# Internalization of Anti-Scl-70-Positive Immunoglobulin Inhibits Topoisomerase I and Drives Inflammation

**DOI:** 10.64898/2026.12.28.26371622

**Authors:** Maria Casal-Dominguez, Andreu Fernández-Codina, Sandra Muñoz-Braceras, Peter D. Burbelo, Shamima Islam, Gustaf Wigerblad, Faiza Naz, Gustavo Gutierrez-Cruz, Travis B. Kinder, Julio Huapaya, Enmanuel A. Leiva-Murillo, Rosana Albertos, Alfredo Guillen-Del-Castillo, Carmen Pilar Simeon-Aznar, Albert Selva-O’Callaghan, Jose C. Milisenda, Anthony F. Suffredini, John A. Chiorini, Stefania Dell’Orso, Dana P. Ascherman, Janet E. Pope, Andrew L. Mammen, Iago Pinal-Fernandez

**Author notes:** **Correspondence:** Andrew L. Mammen M.D., Ph.D. or Iago Pinal-Fernandez, M.D., Ph.D., Muscle Disease Section, National Institute of Arthritis and Musculoskeletal and Skin Diseases, National Institutes of Health, 50 South Drive, Room 1141, Building 50, MSC 8024, Bethesda, MD 20892, USA. These authors contributed equally to this project (Maria Casal-Dominguez, Andreu Fernández-Codina). These authors contributed equally to this project (Janet E. Pope, Andrew L. Mammen, Iago Pinal-Fernandez).

## Abstract

**Objectives:** Although anti-Scl-70 autoantibodies inhibit topoisomerase I (TOP1) in biochemical assays and immunoglobulin deposits have been observed in the nuclei of patient cells, the intracellular effects of these autoantibodies remain poorly characterized. We therefore explored the transcriptional response to intracellular delivery of anti-Scl-70-positive immunoglobulin and assessed whether this response was consistent with TOP1 inhibition.

**Methods:** We delivered purified immunoglobulin into human fibroblasts by electroporation and performed bulk RNA sequencing. We compared responses to 11 anti-Scl-70-positive samples and 61 comparator samples using differential gene expression, pathway analysis, and gene co-expression analyses. We also compared intracellular delivery with passive antibody exposure and with TOP1 inhibitors camptothecin and topotecan.

**Results:** Intracellular delivery of anti-Scl-70-positive immunoglobulin elicited a robust and coordinated transcriptional response, with 12,084 differentially expressed genes (7,321 upregulated and 4,763 downregulated). This response overlapped with that induced by the TOP1 inhibitors camptothecin and topotecan. Compared with healthy controls, pathway analysis showed that internalization of anti-Scl-70-positive immunoglobulin activated p53 and inflammatory pathways and suppressed cell-cycle pathways. Inflammatory signatures included increased expression of *IL1A*, *IL1B*, *IL6*, *IL12A*, and *IL11*, as well as genes associated with cGAS-STING signaling and the AP-1 transcription factor complex.

**Conclusions:** Intracellular delivery of anti-Scl-70-positive immunoglobulin induced a transcriptional response consistent with TOP1 inhibition and reactive activation of inflammatory pathways. These findings support a role for intracellular anti-Scl-70 autoantibodies in the pathogenesis of systemic sclerosis.

**KEY MESSAGES:** *What is already known on this topic.:* Nuclear immunoglobulin deposits occur in anti-Scl70-positive systemic sclerosis (SSc), and autoantibodies from these patients can inhibit DNA topoisomerase I (TOP1) in biochemical assays.

*What this study adds.:* When delivered into fibroblasts, immunoglobulin from anti-Scl70-positive patients induced gene expression changes that paralleled those induced by two TOP1-targeting drugs. The transcriptional response included marked activation of several inflammatory pathways.

*How this study might affect research, practice or policy.:* This reproducible fibroblast response provides candidate markers for assessing the functional activity of immunoglobulin from anti-Scl70-positive patients and highlights inflammatory pathways that warrant investigation as therapeutic targets. The findings support the hypothesis that these autoantibodies contribute to SSc pathogenesis.

## INTRODUCTION

Autoantibodies against intracellular proteins are hallmarks of many autoimmune diseases, yet their contribution to disease pathogenesis remains debated because the plasma membrane limits access to their targets. In our myositis studies, we observed intracellular immunoglobulin accumulation in patient muscle biopsies and identified transcriptional changes consistent with impaired autoantigen function both in the biopsies [1,2] and in living cells after intracellular antibody delivery [2]. Subsequent spatial transcriptomic analyses linked these changes to tissue injury and suggested that local plasma cells may contribute to autoantibody internalization [3].

Anti-Scl70 autoantibodies are among the major autoantibodies associated with diffuse cutaneous systemic sclerosis (SSc) [4] and recognize DNA topoisomerase I (TOP1) [5], an enzyme that relieves torsional stress during transcription and replication. We recently observed nuclear immunoglobulin accumulation in the skin of patients with anti-Scl70-positive SSc, extending earlier reports of epidermal nuclear immunoglobulin in SSc [3,6]. Independent studies have reported that some anti-TOP1 antibodies can enter the nucleus [7,8].

It was previously recognized that anti-Scl70 autoantibodies can inhibit TOP1 activity in purified enzyme preparations and cell extracts [4,9,10]. However, their effects in living cells remain poorly characterized. To assess the consequences of intracellular exposure, we delivered purified immunoglobulin from anti-Scl70-positive patients directly into human fibroblasts. We then compared the resulting transcriptional response with those induced by the TOP1 inhibitors camptothecin and topotecan to assess whether it was consistent with impaired TOP1 function.

## METHODS

### Study design and participants

We studied immunoglobulin from patients with anti-Scl70-positive SSc, healthy donors and patients with other autoantibodies. Participants with SSc met the 2013 ACR/EULAR classification criteria for SSc [11], and participants with autoantibody-positive myositis met the NIH criteria [12].

### Standard protocol approvals and patient consent

Study samples were obtained under protocols approved by the institutional review boards of the National Institutes of Health, Hospital Clinic of Barcelona and Western University. All participants provided written informed consent. The study was conducted in accordance with applicable guidelines and regulations.

### Autoantibody testing

Anti-Scl70 positivity was confirmed by Euroimmun line immunoblot and the luciferase immunoprecipitation system (LIPS). We performed LIPS as previously described [13-15]. Serum was incubated with luciferase-tagged TOP1 [14]. Antigen-antibody complexes were immunoprecipitated and washed, and retained luminescence was measured after substrate addition.

### Immunoglobulin purification

Immunoglobulin was purified from serum using AmMag Protein A magnetic beads (GenScript, L00695). For each preparation, 32 µL of bead slurry was washed with phosphate-buffered saline (pH 7.0), treated with 0.1 M NaOH and washed again. The beads were incubated with 80 µL of serum for two hours at room temperature with rotation. After washing, immunoglobulin was eluted in 20 µL of 0.1 M glycine (pH 2-3) and immediately neutralized with approximately 1 µL of 1 M Tris (pH 8.5) per eluate. Eluate pH was checked, immunoglobulin concentration was measured by NanoDrop, and preparations were stored at −80°C.

### Immunoglobulin internalization

Adult human dermal fibroblasts (Lonza, CC-2511) were expanded in culture and electroporated in 20 µL of purified immunoglobulin using the 4D-Nucleofector 96-well unit (Lonza, AAF-1003S) and program CA137. Cells were harvested 24 hours after electroporation for RNA extraction.

### Passive exposure and camptothecin treatment

In a separate fibroblast experiment, we compared electroporation, camptothecin treatment, and passive exposure using purified immunoglobulin from one healthy donor and one patient with anti-Scl-70 antibodies. At 0 nM camptothecin, each exposure method included cultures receiving healthy-donor immunoglobulin and receiving anti-Scl70-positive immunoglobulin. Additional cultures receiving healthy-donor immunoglobulin were exposed to 5, 10, 50 or 100 nM camptothecin. We harvested the cells 24 hours after exposure for RNA extraction.

### RNA sequencing and statistical analysis

Fibroblast bulk RNA sequencing was processed as previously described [1,2,16-20]. In brief, counts were quantified with Salmon against GRCh38 (GENCODE release 39), and transcript estimates were summarized to gene-level counts with tximport. Before subsetting samples for each contrast, we retained genes with a count greater than 10 in at least one sample. Counts were normalized using the trimmed mean of M values (TMM) method in edgeR (v4.4.2) [21]. Differential expression was assessed using voom precision weights and limma (v3.62.2) with empirical Bayes moderation [22,23]. We adjusted P values using the Benjamini-Hochberg (BH) procedure and defined differential expression at q<0.05. For the primary analysis, we compared anti-Scl70 with all other preparations. For plots of the leading genes, we required mean log₂ counts per million >1. We assessed co-expression by Spearman correlation across the 11 anti-Scl70 cultures. In the separate dose-response experiment, we modeled camptothecin concentration as a continuous variable in the 37 healthy-control cultures, adjusting for electroporation or passive exposure.

For Hallmark enrichment, we ranked genes from the anti-Scl70 versus healthy-donor comparison by their signed moderated *t* statistic. We tested the 50 human MSigDB Hallmark gene sets (v2026.2) [24] using fgseaMultilevel from fgsea (v1.32.4), with gene-set sizes of 15-500.

### Comparison with TOP1-inhibitor responses

We analyzed five topotecan contrasts from three public GEO studies. These comprised MCF7 cells treated with 1 µM for 24 hours (GSE138442) [25], primary human astrocytes treated with 300 nM for 24 or 48 hours (GSE90052) [26], and NCI-60 cell lines treated with 10 or 1000 nM for 24 hours (GSE116450) [27]. We analyzed microarray expression with limma. We quantile-normalized the MCF7 series and used the deposited log₂ expression values for the other studies. When multiple probes mapped to the same unambiguous gene symbol, we retained the probe with the highest mean expression.

We used one-sided Fisher exact tests with BH correction to assess overlap between anti-Scl70 and drug-response gene sets defined at q<0.05. Each test used the genes measured in both datasets as its background.

### Supplementary myoblast analysis

We reanalyzed previously reported bulk RNA sequencing data from primary human skeletal myoblasts harvested 24 and 72 hours after immunoglobulin delivery [2,3]. In those experiments, immunoglobulin was purified with protein G and delivered using the Lonza 4D-Nucleofector X Unit, program EY100 and the P5 Primary Cell kit. Cells were plated in differentiation medium after nucleofection. Each time point included 52 samples, with the same three anti-Scl70 and four healthy-donor preparations.

Directional fibroblast-myoblast overlap was assessed using Fisher exact tests across shared gene identifiers, with BH correction across comparisons.

## RESULTS

### Intracellular delivery of anti-Scl70-positive immunoglobulin alters gene expression in human fibroblasts

We electroporated human fibroblasts with purified immunoglobulin from 72 individuals and measured gene expression 24 hours later. Eleven cultures received immunoglobulin from patients with anti-Scl70 autoantibodies, seven received immunoglobulin from healthy controls, and 54 received immunoglobulin from patients with other autoantibodies (Supplementary Table S1).

Compared with the 61 other immunoglobulin preparations, anti-Scl70-positive immunoglobulin altered the expression of 12 084 of the 29 312 genes tested (41.2%, q<0.05). Of these, 7 321 were upregulated and 4 763 were downregulated (Figures 1 and 2, Supplementary Table S2). Among the most strongly associated genes, *MAB21L1* expression increased nearly sixfold (q=1.1×10⁻³³) and *BTG2* expression increased 12-fold (q=1.2×10⁻³⁰). Conversely, *TWIST2* expression fell to approximately one-eighth of that observed in the comparator cultures (q=6.2×10⁻²³, Supplementary Table S3).

**Figure 1.**
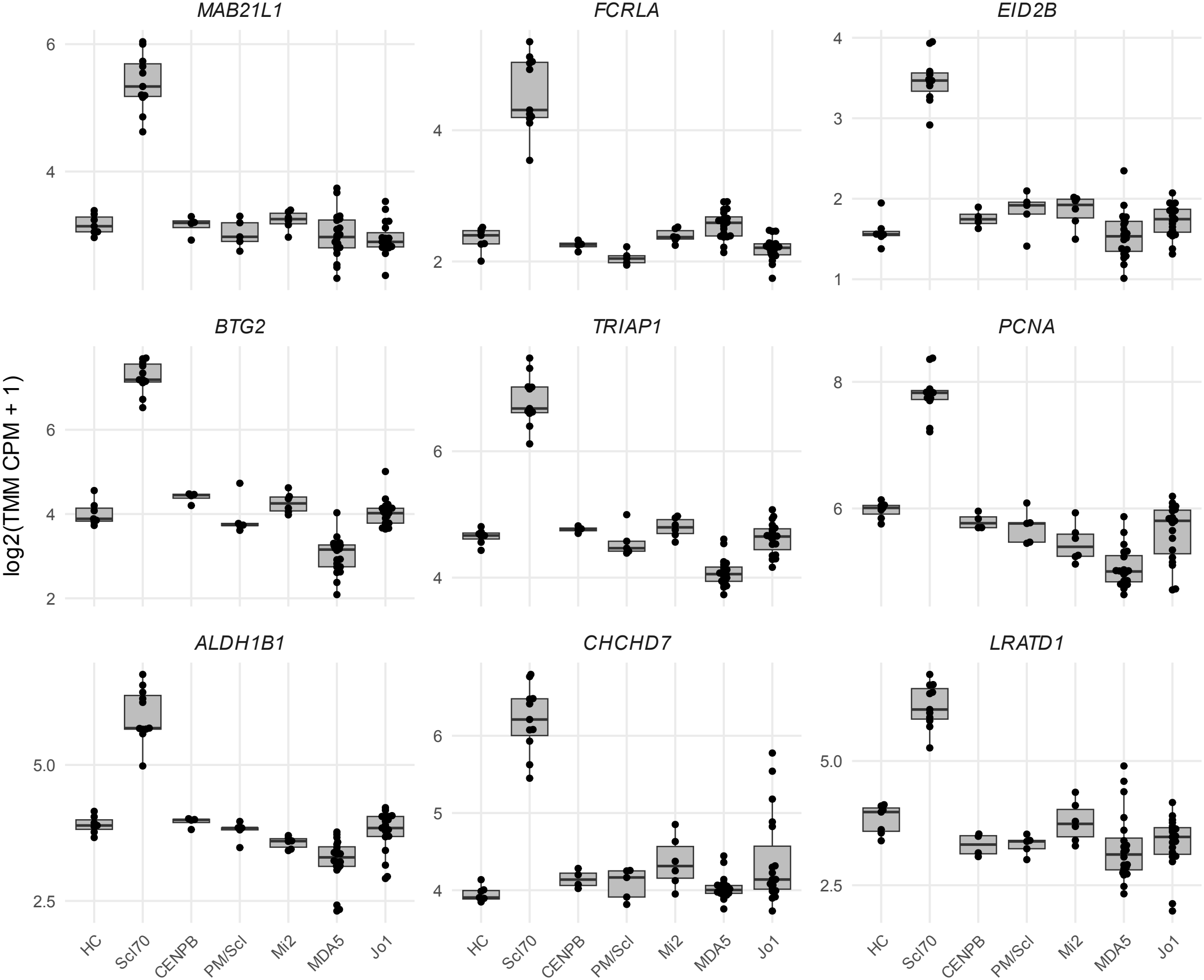
Leading fibroblast genes induced by anti-Scl70-positive immunoglobulin. The nine most significant genes meeting the expression threshold are shown for all 72 cultures. Each point represents a culture exposed to one donor’s immunoglobulin. Boxes show the median and interquartile range of normalized expression. HC, healthy control.

**Figure 2.**
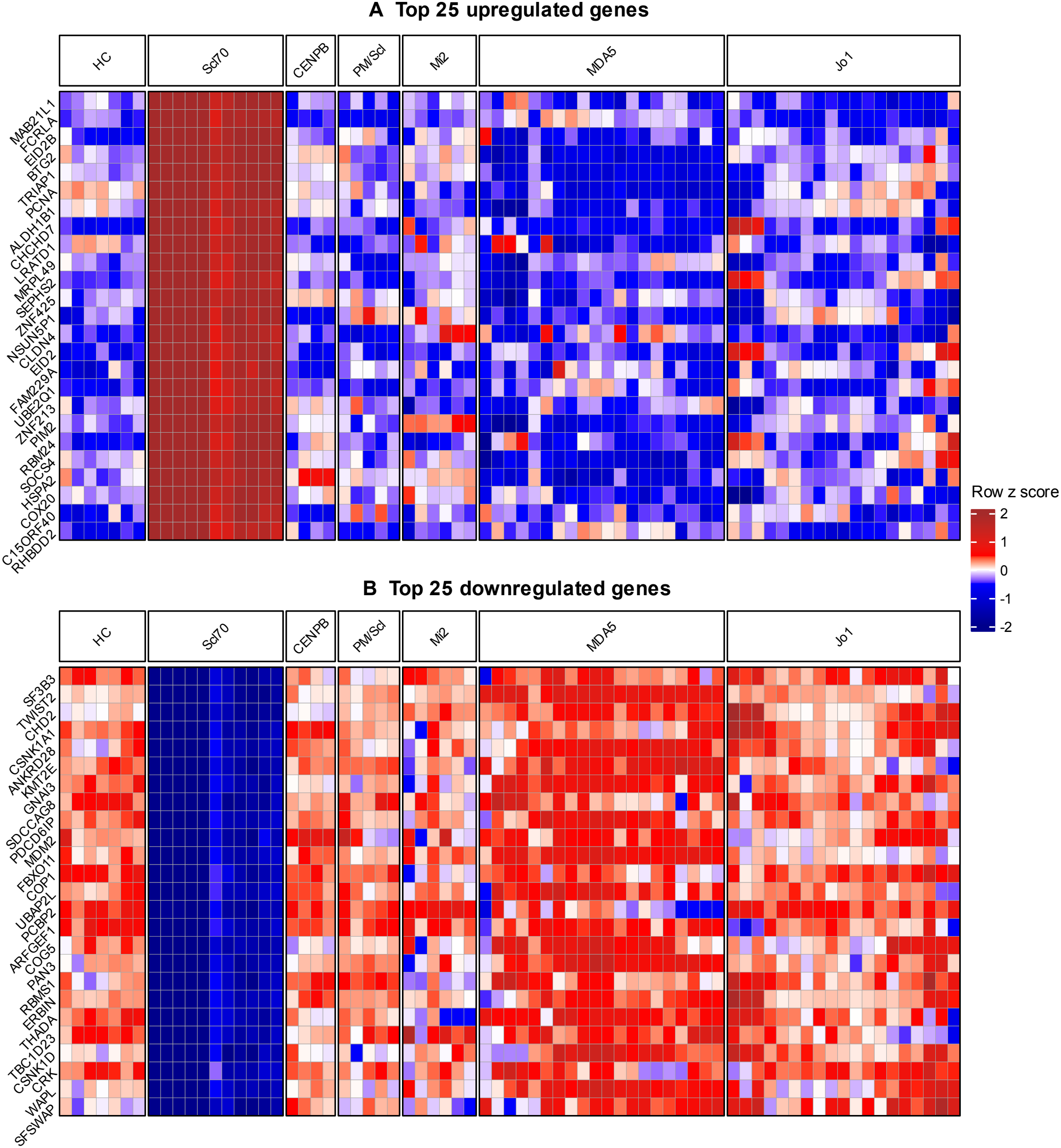
Genes upregulated and downregulated after intracellular delivery of anti-Scl70-positive immunoglobulin. The 25 leading upregulated genes (A) and 25 leading downregulated genes (B) are ranked by P value. Each column represents one fibroblast culture. Cultures are clustered within immunoglobulin groups and shown in the same order in both panels. Colors show expression relative to each gene’s mean across cultures.

Passive exposure to anti-Scl-70-positive immunoglobulin produced substantially weaker biological effects than intracellular delivery by electroporation (Figure 3A and Supplementary Figure S1A).

**Figure 3.**
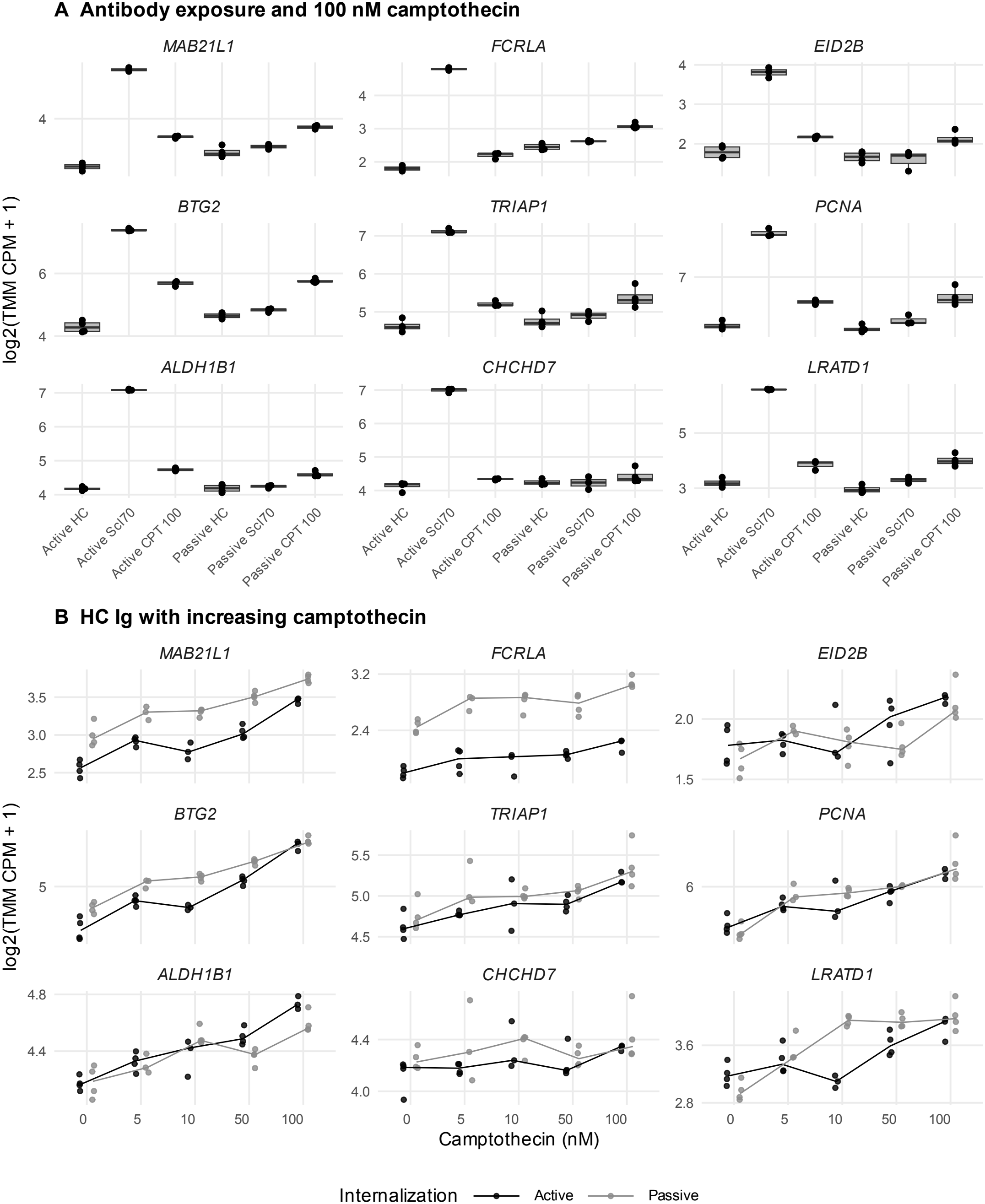
Expression of the leading anti-Scl70-responsive genes after electroporation, passive exposure and camptothecin treatment. (A) Fibroblasts received anti-Scl70 or healthy-control (HC) immunoglobulin without drug, or HC immunoglobulin with 100 nM camptothecin, under each delivery condition. (B) Expression across the camptothecin dose series in cultures receiving HC immunoglobulin. Each point is one culture. Boxes show medians and interquartile ranges. Lines connect medians after electroporation (black) or passive exposure (gray).

### Anti-Scl70-positive immunoglobulin increases expression of p53 and inflammatory response genes and decreases expression of cell-cycle genes

To identify the biological processes affected by anti-Scl70-positive immunoglobulin, we compared fibroblasts receiving these preparations with those receiving healthy-control immunoglobulin. Of the 50 Hallmark gene sets, 10 were enriched among genes with increased expression and 11 among genes with decreased expression (q<0.05, Figure 4 and Supplementary Table S4). The strongest positive signals included the p53 pathway (normalized enrichment score [NES] 2.55, q=4.1×10⁻¹⁸) and TNFα signaling via NF-κB (NES 2.32, q=2.3×10⁻¹³). The strongest negative signals involved genes required for cell division, including the mitotic spindle (NES −3.05, q=4.5×10⁻³¹), the G2/M checkpoint (NES −2.97, q=2.4×10⁻²⁸) and E2F targets (NES −2.61, q=6.1×10⁻¹⁹).

**Figure 4.**
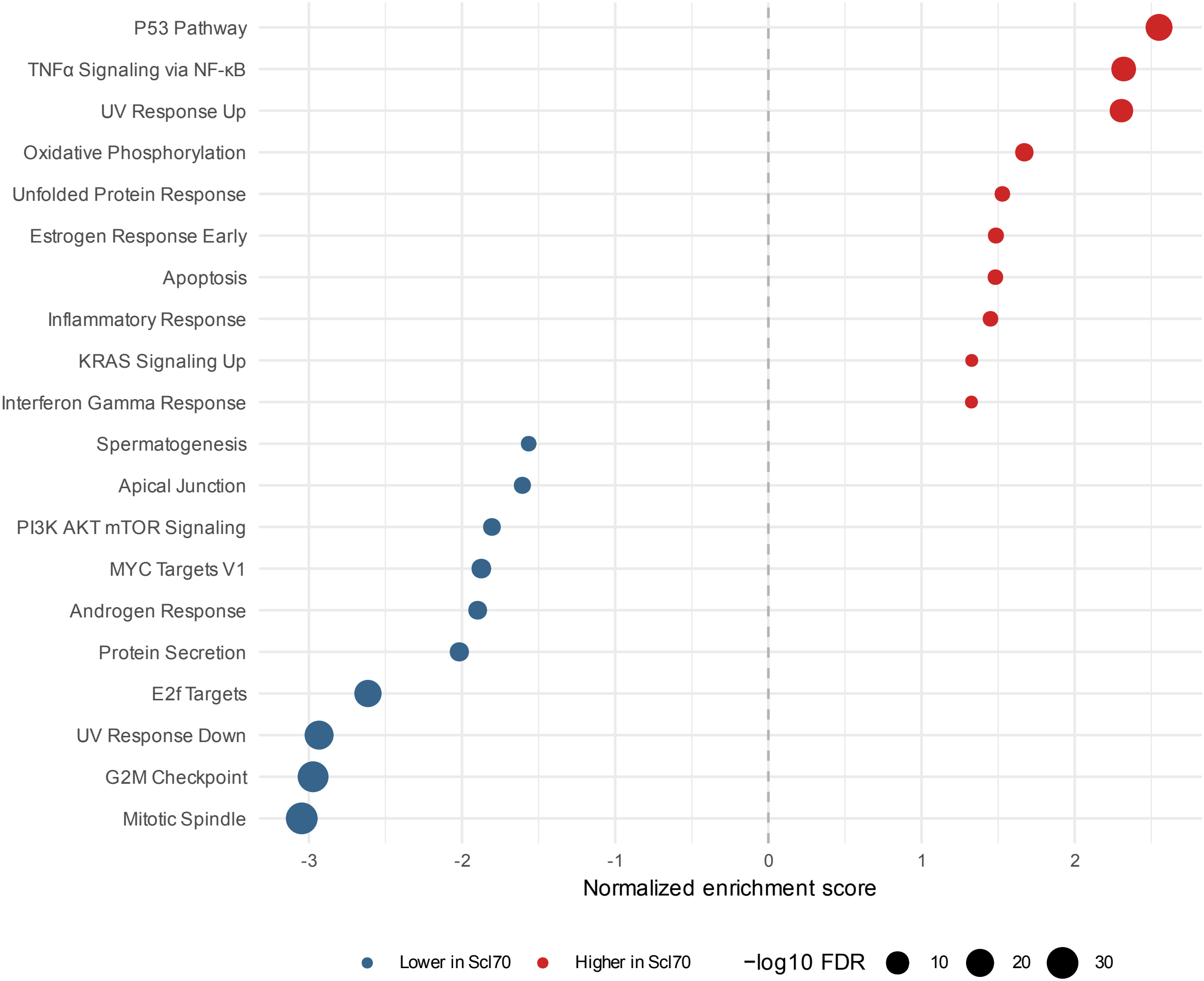
Hallmark pathways enriched in fibroblasts receiving anti-Scl70-positive immunoglobulin compared with healthy-control immunoglobulin. Positive scores indicate higher expression in the anti-Scl70 group and negative scores indicate lower expression. Larger points indicate stronger statistical evidence. Up to ten pathways are shown in each direction.

The inflammatory response was also apparent at the level of individual genes. Compared with all 61 comparator preparations, anti-Scl70-positive immunoglobulin increased the expression of *IL1A* approximately 12-fold (q=7.3×10⁻⁶), *IL1B* 22-fold (q=1.6×10⁻¹³) and *IL12A* 18-fold (q=1.3×10⁻²¹). *IL11* and the stress-responsive transcription factors *FOS* and *ATF3* were also upregulated (all q<0.01). The comparison with healthy-control immunoglobulin additionally showed increased expression of *IL6* (q=2.4×10⁻⁵) and *STING1*, which encodes the adaptor in the cGAS-STING DNA-sensing pathway (q=8.9×10⁻⁵). Among AP-1 family members, *FOSB* and *JUNB* were higher than in healthy-control cultures (q=0.039 and q=1.6×10⁻⁶, respectively, Supplementary Figure S2). Ligand and receptor expression also changed across the interleukin, chemokine and TNF superfamilies (Supplementary Figures S3-S8). For interferons, only receptor genes were differentially expressed (Supplementary Figures S9 and S10). All three TGF-β ligand genes were upregulated, whereas *TGFBR2* and *TGFBR3* were downregulated (Supplementary Figure S11). All three classical HLA class I genes and several class II genes were also upregulated (Supplementary Figure S12).

The magnitude of the transcriptional response varied across the 11 anti-Scl70-positive preparations, but the genes varied together. Immunoglobulin associated with higher expression of one of the leading upregulated genes tended to show higher expression of the others. Among the 25 leading upregulated genes, all 300 pairwise correlations were positive (median Spearman ρ=0.85). The same pattern was more pronounced among the 25 leading downregulated genes, for which all 300 correlations were positive (median ρ=0.91, Figure 5).

**Figure 5.**
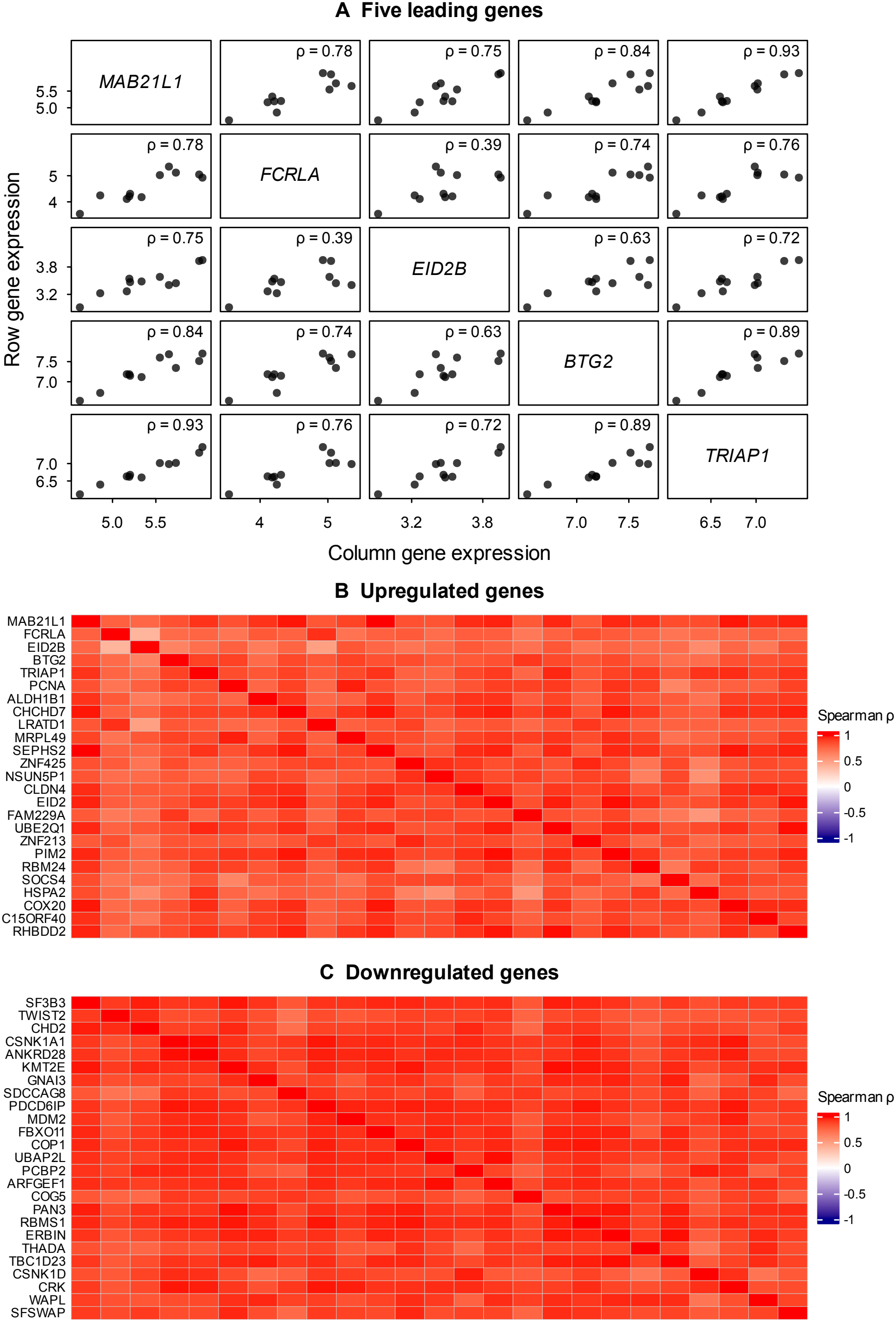
Co-expression of anti-Scl70-responsive genes in fibroblasts. (A) Expression of the five leading genes across the 11 anti-Scl70 preparations. Each point represents one preparation, and each plot gives the Spearman correlation for that pair. (B, C) Pairwise correlations among the 25 leading upregulated genes (B) and the 25 leading downregulated genes (C).

### Camptothecin and topotecan reproduce the anti-Scl70 transcriptional response

We next asked whether pharmacological inhibition of TOP1 reproduced the changes observed after intracellular delivery of anti-Scl70-positive immunoglobulin. In fibroblasts receiving healthy-control immunoglobulin, expression of the most upregulated genes in the anti-Scl-70 experiment rose with camptothecin concentration (0-100 nM, q<0.05, Figure 3B). In the reciprocal analysis, the genes most strongly associated with camptothecin concentration showed significant changes in the same direction in the original anti-Scl-70 cohort (Supplementary Table S2).

This overlap extended well beyond the leading genes. Of the 10 653 anti-Scl70-responsive genes that could be matched between experiments, 5 516 (51.8%) also responded to camptothecin, compared with 4 475 of 11 048 (40.5%) of the remaining genes (odds ratio [OR] 1.58, q=4.9×10⁻⁶²). Among the 5 516 genes that responded to both treatments, 4 320 (78.3%) changed in the same direction. Genes upregulated by anti-Scl70-positive immunoglobulin were preferentially upregulated by camptothecin (OR 2.75, q=1.0×10⁻¹⁹⁷), and the association was stronger for genes downregulated by both treatments (OR 3.96, q=5.3×10⁻³⁰¹, Table 1). Expression of *IL1A*, *IL1B*, *IL6*, *IL12A*, *IL11* and *FOS* increased with camptothecin concentration (all q<3×10⁻⁶). *FOSB*, *NFKB2* and *STING1* also increased with dose (all q<0.005). All nine genes were upregulated in fibroblasts receiving anti-Scl70-positive immunoglobulin compared with healthy-control immunoglobulin (all q<0.04, Figure 6).

**Figure 6.**
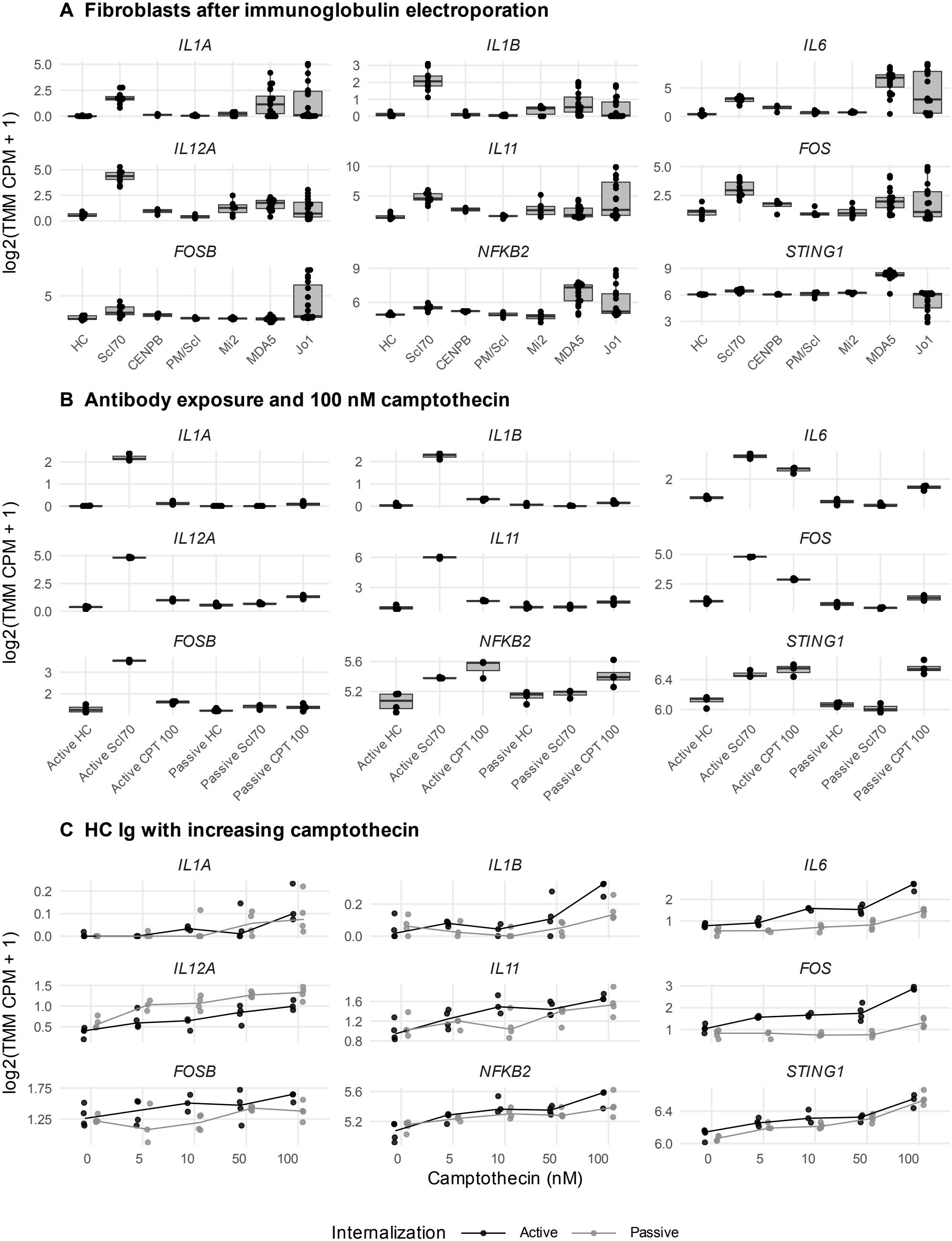
Expression of five interleukins, *FOS*, *FOSB*, *NFKB2* and *STING1* after intracellular immunoglobulin delivery and camptothecin treatment. (A) Fibroblasts from the primary cohort, grouped by immunoglobulin preparation. (B) Electroporation and passive exposure to anti-Scl70 or healthy-control (HC) immunoglobulin without drug, or to HC immunoglobulin with 100 nM camptothecin. (C) Camptothecin dose series in cultures receiving HC immunoglobulin. Each point represents one culture. Boxes show medians and interquartile ranges. Lines connect medians after electroporation (black) or passive exposure (gray).

**Table 1.** Overlap between the fibroblast anti-Scl70 response and responses to TOP1 inhibitors. The anti-Scl70 group was compared with all other immunoglobulin groups. Each fraction uses genes measured in both datasets. “Other” denotes genes outside the anti-Scl70 gene set for that column. Directional columns require a change in the same direction, while the all-gene column includes changes in either direction. The composite counts genes responsive in any of the five public topotecan comparisons among genes measured in all five. P values are from one-sided Fisher exact tests.

| **TOP1-inhibitor response** | **All genes** |  |  | **Upregulated genes** |  |  | **Downregulated genes** |  |  |
|  | **Scl70 DE** | **Other** | **P value** | **Scl70 DE** | **Other** | **P value** | **Scl70 DE** | **Other** | **P value** |
|---|---|---|---|---|---|---|---|---|---|
| Human fibroblasts<br>Camptothecin 0–100 nM | 52%<br>(5516/10653) | 41%<br>(4475/11048) | 1.3×10<sup>−62</sup> | 38%<br>(2361/6151) | 18%<br>(2870/15550) | 7.3×10<sup>−199</sup> | 44%<br>(1959/4502) | 16%<br>(2801/17199) | 1.7×10<sup>−302</sup> |
| Public topotecan<br>composite | 83%<br>(4583/5504) | 70%<br>(3564/5111) | 1.3×10<sup>−61</sup> | 64%<br>(1657/2578) | 42%<br>(3358/8037) | 7.5×10<sup>−89</sup> | 62%<br>(1823/2926) | 31%<br>(2420/7689) | 1.3×10<sup>−182</sup> |
| MCF7 (GSE138442)<br>1 µM; 24 h | 36%<br>(2879/7933) | 29%<br>(2267/7805) | 1.8×10<sup>−22</sup> | 24%<br>(961/4026) | 14%<br>(1621/11712) | 6.5×10<sup>−47</sup> | 26%<br>(1012/3907) | 13%<br>(1552/11831) | 9.3×10<sup>−73</sup> |
| Astrocytes (GSE90052)<br>300 nM; 24 h | 28%<br>(2246/8041) | 19%<br>(1548/8090) | 5.6×10<sup>−40</sup> | 20%<br>(842/4109) | 10%<br>(1155/12022) | 1.8×10<sup>−68</sup> | 23%<br>(894/3932) | 7%<br>(903/12199) | 1.4×10<sup>−136</sup> |
| Astrocytes (GSE90052)<br>300 nM; 48 h | 38%<br>(3088/8041) | 29%<br>(2344/8090) | 4.4×10<sup>−37</sup> | 27%<br>(1123/4109) | 17%<br>(1998/12022) | 2.1×10<sup>−48</sup> | 25%<br>(990/3932) | 11%<br>(1321/12199) | 4.2×10<sup>−100</sup> |
| NCI-60 (GSE116450)<br>10 nM; 24 h | 12%<br>(707/5673) | 10%<br>(540/5296) | 1.0×10<sup>−4</sup> | 9%<br>(234/2673) | 7%<br>(586/8296) | 0.002 | 6%<br>(195/3000) | 3%<br>(232/7969) | 1.1×10<sup>−16</sup> |
| NCI-60 (GSE116450)<br>1000 nM; 24 h | 64%<br>(3625/5673) | 49%<br>(2605/5296) | 8.4×10<sup>−55</sup> | 51%<br>(1374/2673) | 27%<br>(2223/8296) | 5.0×10<sup>−118</sup> | 47%<br>(1410/3000) | 15%<br>(1223/7969) | 2.1×10<sup>−243</sup> |

We observed the same relationship in three published studies of topotecan-treated cells, encompassing MCF7 breast cancer cells, primary astrocytes and the NCI-60 cancer cell line panel. The anti-Scl70-responsive genes overlapped significantly with the topotecan-responsive genes in each of the five comparisons across these studies (all q<0.001). In the combined analysis, genes upregulated after anti-Scl70 immunoglobulin delivery were more likely to be upregulated by topotecan (OR 2.51, q=3.8×10⁻⁸⁸), and downregulated genes were more likely to be downregulated by topotecan (OR 3.60, q=1.6×10⁻¹⁸¹, Table 1). Restricting the primary comparator to healthy-control immunoglobulin also showed overlap with camptothecin (overall OR 2.20) and with the combined topotecan response (overall OR 2.86, Supplementary Table S5).

### Primary human myoblasts share part of the fibroblast response to anti-Scl70-positive immunoglobulin

Intracellular delivery of anti-Scl70-positive immunoglobulin also altered gene expression in primary human skeletal myoblasts. Of the 11 187 fibroblast-responsive genes tested in both cell types, 3 018 (27.0%) were differentially expressed in myoblasts at day 1 (OR 1.87, q=5.7×10⁻⁸⁷) and 1 697 (15.2%) at day 3 (OR 1.33, q=5.0×10⁻¹⁴). The closest correspondence occurred at day 1, particularly among genes downregulated in both cell types (OR 4.82, q=2.0×10⁻²⁵⁴). Thus, a component of the fibroblast response was also present in muscle cells and was most evident at the earlier time point (Supplementary Figure S13 and Supplementary Table S6).

## DISCUSSION

In this study, we show that immunoglobulin from patients with anti-Scl70 autoantibodies alters gene expression after delivery into human cells. Within 24 hours, intracellular delivery into human fibroblasts increased the expression of genes involved in the p53 and inflammatory responses and reduced the expression of genes required for cell division. Of the genes that responded to both anti-Scl70-positive immunoglobulin and camptothecin, 78% changed in the same direction. In our reanalysis of three published datasets [25-27], the anti-Scl70 response overlapped significantly with the topotecan response in all five comparisons (Table 1). These findings extend our previous work in myositis [1,2] by showing that, in a model of systemic sclerosis, intracellular delivery of patient immunoglobulin produces a response consistent with dysfunction of the enzyme targeted by the autoantibody (Figure 7).

**Figure 7.**
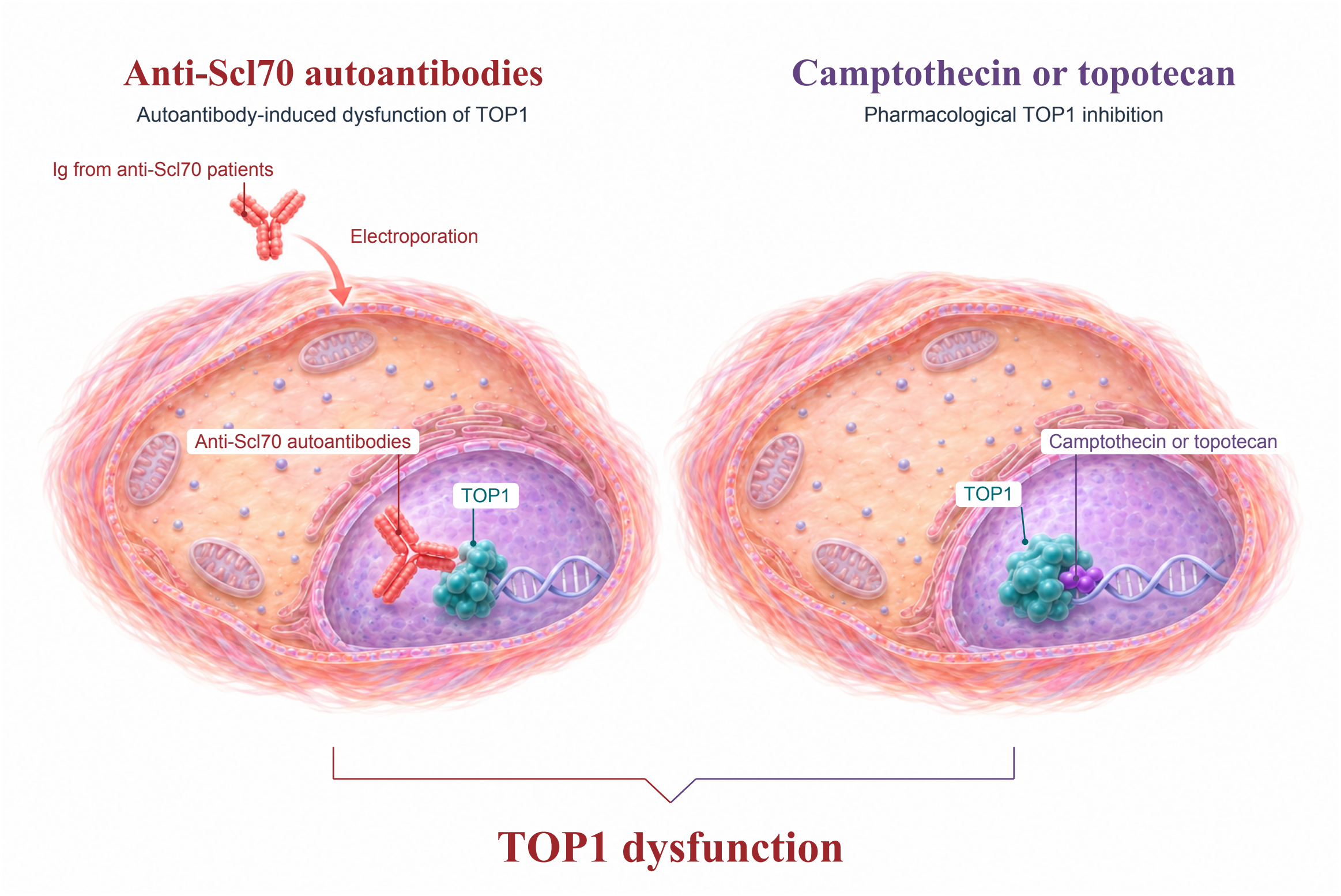
Proposed model of intracellular anti-Scl70 activity in fibroblasts. Intracellular delivery of anti-Scl70-positive immunoglobulin induces a transcriptional response that overlaps the effects of the topoisomerase I inhibitors camptothecin and topotecan.

Nuclear immunoglobulin deposits were described in the skin of patients with SSc more than 30 years ago [6], and we recently demonstrated nuclear immunoglobulin in skin from patients with anti-Scl70-positive SSc [3]. Although this study focused on the effects of the antibody once inside the cell, several mechanisms could account for its intracellular presence. Our spatial transcriptomic studies in myositis identified transfer of cytoplasmic material, including immunoglobulin RNA, from antibody-secreting cells to adjacent cells, suggesting one way in which local plasma cells might contribute to intracellular immunoglobulin accumulation [3]. In a recent preprint, Chepy and colleagues reported that the neonatal Fc receptor contributes to nuclear trafficking of anti-TOP1 antibodies [8]. In our experiments, passive exposure to anti-Scl70-positive immunoglobulin elicited little biological response under the conditions tested (Figure 3A and Supplementary Figure S1A). This observation leaves open whether receptor-mediated trafficking alone delivers sufficient antibody to reproduce the effects of direct intracellular delivery.

Biochemical studies established that immunoglobulin from patients with anti-Scl70 autoantibodies can inhibit the ability of TOP1 to relax supercoiled DNA [4,9,10]. Our experiments connect that observation to a response in living human cells. Leading anti-Scl70-responsive genes increased with increasing concentrations of camptothecin. For the nine genes selected in the antibody experiment, the median increase in expression was approximately eightfold after intracellular antibody delivery and 1.6-fold with 100 nM camptothecin (Figure 3A). These transcriptional effects may arise from different perturbations of the TOP1 catalytic cycle. May and colleagues showed that a patient-derived monoclonal anti-TOP1 antibody inhibited formation of the TOP1-DNA cleavage complex, whereas camptothecin and topotecan stabilize this intermediate [7,25]. Chepy and colleagues reported accumulation of cleavage complexes with the anti-TOP1 preparations they studied [8]. Our data identify a common downstream response while leaving the precise biochemical effect of each patient’s immunoglobulin open.

The transcriptional response to intracellular anti-Scl70-positive immunoglobulin was characterized by increased expression of p53 target genes and decreased expression of genes involved in cell division. Indeed, four of the nine genes most significantly upregulated in fibroblasts following intracellular delivery of anti-Scl70-positive immunoglobulin (*BTG2*, *TRIAP1*, *EID2B* and *PCNA*, Figure 1) are direct transcriptional targets of p53 [28]. Interestingly, camptothecin induces the expression of *BTG2*, an inhibitor of cell proliferation, through a p53 response element in its promoter [29]. Similarly, *TRIAP1*, which promotes cell survival following DNA damage [30], is upregulated in human glioblastoma cells treated with camptothecin [31]. In our reanalysis of publicly available datasets [25-27], *BTG2* and *TRIAP1* were each upregulated in four of the five comparisons involving topotecan treatment. Moreover, three of the four p53 targets (*BTG2*, *TRIAP1* and *PCNA*) were also upregulated in primary human skeletal myoblasts at both 24 and 72 hours. However, only 27% and 15% of the fibroblast-responsive genes tested in both cell types were differentially expressed in myoblasts at 24 and 72 hours, respectively, suggesting that the transcriptional response to intracellular anti-Scl70-positive immunoglobulin depends, in part, on the cell type and time of exposure. DNA damage resulting from TOP1 dysfunction could account for both the induction of p53 target genes and the inflammatory response we observed in fibroblasts. TOP1 poisons can promote micronucleus formation, exposing DNA to cGAS and inducing STING-dependent inflammatory gene expression [32]. DNA damage can also activate NF-κB through distinct ATM- and IL-1α-dependent mechanisms [33]. Consistent with these observations, both intracellular delivery of anti-Scl70-positive immunoglobulin and treatment with 100 nM camptothecin increased the expression of *STING1*, *NFKB2* and *RELB*. The latter two genes encode components of the noncanonical NF-κB pathway [34,35], suggesting that RelB-p52 signaling may also contribute to this response.

The induction of inflammatory pathways is of particular interest given their potential contribution to fibroblast activation and fibrosis in SSc. Both intracellular anti-Scl70-positive immunoglobulin and camptothecin increased the expression of *IL1A*, *IL1B*, *IL6*, *IL11* and *IL12A*, as well as the stress-responsive transcription factors shown in Figure 6. Compared with healthy-control immunoglobulin, anti-Scl70-positive immunoglobulin increased *IL6* expression approximately 19-fold (q=2.4×10⁻⁵). Similarly, immune complexes from anti-Scl70-positive patients have been shown to increase IL-6 secretion by healthy dermal fibroblasts [36]. The concomitant upregulation of *IL1A* is particularly relevant since, in fibroblasts derived from affected skin of patients with SSc, inhibition of IL-1α reduces IL-6 production and inhibition of IL-6 decreases type I procollagen synthesis [37]. We also observed increased expression of *TGFB2* and *IL11* (Figure 6 and Supplementary Figure S11), consistent with previous studies demonstrating that IL-11 mediates TGF-β2-induced myofibroblast differentiation in SSc [38]. Finally, *IL12A* expression increased approximately 18-fold compared with all comparator preparations (q=1.3×10⁻²¹). Interestingly, the *SCHIP1-IL12A* region is an established SSc susceptibility locus [39]. Studies of patients with anti-Scl70-positive SSc have also identified enrichment of stress response genes in skin biopsies [40] and of cytokine-receptor interactions in dermal fibroblasts from patients with early diffuse cutaneous disease [41]. Taken together, these findings suggest that interference with TOP1 function could contribute to inflammation and fibrosis in SSc. An important next step is to determine whether fibroblasts containing nuclear immunoglobulin in the skin of patients with SSc preferentially express these inflammatory genes and secrete the corresponding cytokines.

These findings also suggest a potential use for functional autoantibody testing. Conventional serology establishes that a patient’s immunoglobulin recognizes TOP1 and can quantify that binding. A cellular assay could measure how strongly that patient’s immunoglobulin alters gene expression once it gains access to the intracellular space of a fibroblast. Across the 11 anti-Scl70-positive immunoglobulins tested, the leading genes varied together, and the follow-up experiment reproduced their induction. These genes provide candidates for a small functional assay. Its clinical value would depend on whether it provides information about tissue involvement or disease course beyond that available from antibody status and titer.

Our study has several limitations. First, we used polyclonal immunoglobulin from anti-Scl70-positive patients. The similarities between the effects of these preparations and those of camptothecin and topotecan implicate TOP1 dysfunction. Measuring TOP1 activity and gene expression in cells treated with affinity-purified anti-Scl70 autoantibodies or with patient immunoglobulin before and after selective depletion of these antibodies would help confirm this mechanism. Second, our comparison of electroporation with passive exposure included immunoglobulin from only one patient and one healthy control. However, given that we [3] and others [6,8] have previously demonstrated the presence of immunoglobulin within the nuclei of skin cells from patients with SSc, our objective was to determine whether these antibodies have functional effects once inside human cells. Elucidating the mechanisms by which they enter cells *in vivo* was beyond the scope of this study. Finally, we studied only fibroblasts and myoblasts. Determining whether intracellular anti-Scl70 autoantibodies elicit similar responses in other cell types, particularly immune cells, could further our understanding of the mechanisms underlying inflammation in SSc.

Despite these limitations, the findings were consistent across the original cohort, the drug experiment and the published topotecan datasets. When delivered into human fibroblasts, immunoglobulin from anti-Scl70-positive patients elicited a coordinated cellular response that reproduced major transcriptional effects of TOP1 inhibition and showed evidence of activation of multiple inflammatory pathways. These findings support a potential role for anti-Scl70 autoantibodies in SSc pathogenesis.

## Contributorship

All authors contributed to study conception and design, data interpretation, substantive manuscript review, and approval of the final draft.

## Acknowledgments

We thank Julie Thompson for coordinating and maintaining the NIH Natural History Protocol. We thank the NIAMS Sequencing staff for their technical support.

## Ethics approval and consent

Study samples were obtained under institutional review board-approved protocols at the National Institutes of Health, Hospital Clinic, and Western University. Written informed consent was obtained from participants, and methods were performed in accordance with relevant guidelines and regulations.

## Data availability

Anonymized data not published within the article are available upon reasonable request to qualified investigators. External data are available in GEO under GSE138442, GSE90052 and GSE116450.

## Patient and public involvement

Patients and/or the public were not involved in the design, conduct, reporting or dissemination plans of this research.

## Declaration of generative AI and AI assisted technologies in the writing process

During preparation of this work, the authors used OpenAI Codex to assist with drafting, code development and figure preparation from experimental data. Following its use, the authors thoroughly reviewed and edited the content as necessary, taking full responsibility for the final version of the publication.

## SUPPLEMENTARY FIGURE LEGENDS

**Supplementary Figure S1.** Leading genes associated with camptothecin dose in fibroblasts. (A) The nine leading genes are shown after electroporation or passive exposure under the six conditions in Figure 3A. (B) The same genes are shown across the dose series in cultures receiving healthy-control immunoglobulin. Each point represents one culture. Lines connect medians after electroporation (black) or passive exposure (gray).

**Supplementary Figure S2.** Stress and innate immune signaling genes in fibroblasts. The panel includes the AP-1 family members *JUN*, *JUNB*, *FOS* and *FOSB*, together with genes involved in DNA sensing and NF-κB signaling. Each point represents a fibroblast culture, grouped by the immunoglobulin it received. Genes are ordered by P value for anti-Scl70 versus healthy-control immunoglobulin.

**Supplementary Figure S3.** Interleukin expression in fibroblasts. Interleukin genes meeting q<0.05 in the anti-Scl70 versus healthy-control comparison are shown across all immunoglobulin groups. Each point represents one culture.

**Supplementary Figure S4.** Interleukin receptor expression in fibroblasts. Receptor genes meeting q<0.05 in the anti-Scl70 versus healthy-control comparison are shown across all immunoglobulin groups. Each point represents one culture.

**Supplementary Figure S5.** Chemokine ligand expression in fibroblasts. Chemokine genes meeting q<0.05 in the anti-Scl70 versus healthy-control comparison are shown across all immunoglobulin groups. Each point represents one culture.

**Supplementary Figure S6.** Chemokine receptor expression in fibroblasts. Receptor genes meeting q<0.05 in the anti-Scl70 versus healthy-control comparison are shown across all immunoglobulin groups. Each point represents one culture.

**Supplementary Figure S7.** TNF superfamily ligand expression in fibroblasts. Ligand genes meeting q<0.05 in the anti-Scl70 versus healthy-control comparison are shown across all immunoglobulin groups. Each point represents one culture.

**Supplementary Figure S8.** TNF receptor superfamily expression in fibroblasts. Receptor genes meeting q<0.05 in the anti-Scl70 versus healthy-control comparison are shown across all immunoglobulin groups. Each point represents one culture.

**Supplementary Figure S9.** Interferon ligand expression in fibroblasts. Type I, II and III interferon genes are shown across all immunoglobulin groups, including genes with low or undetectable expression. Each point represents one culture.

**Supplementary Figure S10.** Interferon receptor expression in fibroblasts. The five receptor genes are shown across all immunoglobulin groups. Each point represents one culture.

**Supplementary Figure S11.** TGF-β ligands and receptors in fibroblasts. The three TGF-β ligand genes (A) and three receptor genes (B) are shown across all immunoglobulin groups. Each point represents one culture.

**Supplementary Figure S12.** HLA expression in fibroblasts. Selected class I and class II HLA genes are shown across all immunoglobulin groups. Each point represents one culture.

**Supplementary Figure S13.** Fibroblast-responsive genes shared with primary skeletal myoblasts. The 25 leading upregulated (A) and 25 leading downregulated (B) fibroblast genes that also differed in myoblasts at either time point are shown for fibroblasts and for myoblasts at 24 and 72 hours. Genes follow the fibroblast P-value order. Colors show relative expression within each cohort, with samples clustered within immunoglobulin groups.

## SUPPLEMENTARY TABLE LEGENDS

**Supplementary Table S1.** Immunoglobulin preparations in the primary fibroblast cohort. Counts give the number of individuals contributing immunoglobulin to each group.

**Supplementary Table S2.** Differentially expressed genes in fibroblasts receiving anti-Scl70-positive immunoglobulin compared with all other preparations. Genes are ranked by P value. Log₂ fold changes and adjusted P values are also given for the comparison with healthy controls.

**Supplementary Table S3.** The nine leading genes downregulated in fibroblasts receiving anti-Scl70-positive immunoglobulin compared with all other preparations. Results for the comparison with healthy controls are shown alongside the primary comparison.

**Supplementary Table S4.** Hallmark enrichment in fibroblasts receiving anti-Scl70-positive immunoglobulin compared with healthy controls. The normalized enrichment score, gene-set size and adjusted P value are shown for all 50 pathways.

**Supplementary Table S5.** Overlap between the fibroblast anti-Scl70 response relative to healthy-control immunoglobulin and responses to TOP1 inhibitors. The experimental conditions, denominators and directional comparisons follow Table 1.

**Supplementary Table S6.** Overlap between the anti-Scl70 responses in fibroblasts and primary skeletal myoblasts. Overall and same-direction overlaps are shown at 24 and 72 hours among genes tested in both cell types.

