## Supplementary Figures S1-S13 and Supplementary Tables S1-S6 for "Internalization of Anti-Scl-70-Positive Immunoglobulin Inhibits Topoisomerase I and Drives Inflammation"

**Supplementary Figure S1.** Leading genes associated with camptothecin dose in fibroblasts. (A) The nine leading genes are shown after electroporation or passive exposure under the six conditions in Figure 3A. (B) The same genes are shown across the dose series in cultures receiving healthy-control immunoglobulin. Each point represents one culture. Lines connect medians after electroporation (black) or passive exposure (gray).

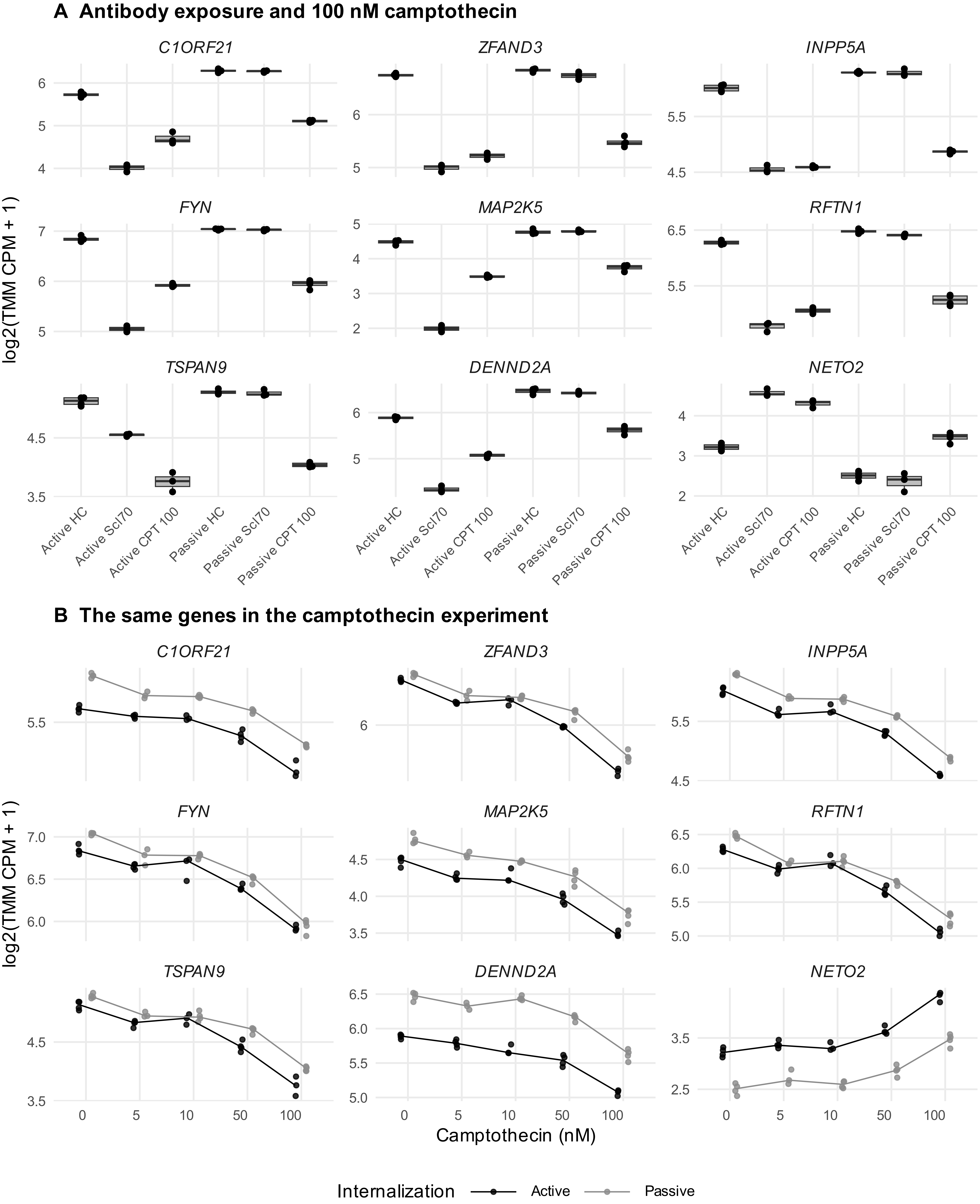

**Supplementary Figure S2.** Stress and innate immune signaling genes in fibroblasts. The panel includes the AP-1 family members *JUN*, *JUNB*, *FOS* and *FOSB*, together with genes involved in DNA sensing and NF-κB signaling. Each point represents a fibroblast culture, grouped by the immunoglobulin it received. Genes are ordered by P value for anti-Scl70 versus healthy-control immunoglobulin.

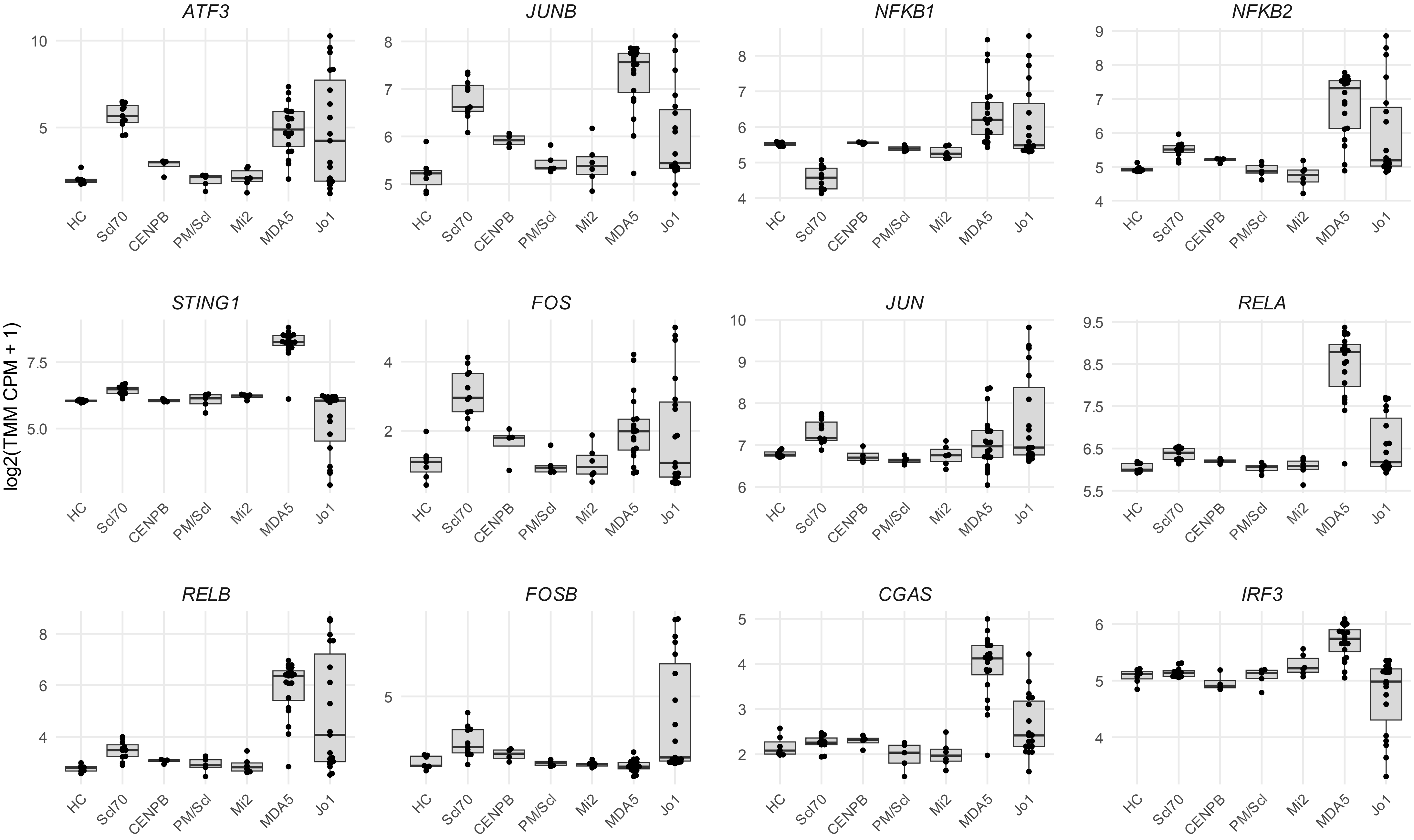



Tested and did not meet BH $q < 0.05$ versus healthy control: CGAS, IRF3.

**Supplementary Figure S3.** Interleukin expression in fibroblasts. Interleukin genes meeting q<0.05 in the anti-Scl70 versus healthy-control comparison are shown across all immunoglobulin groups. Each point represents one culture.

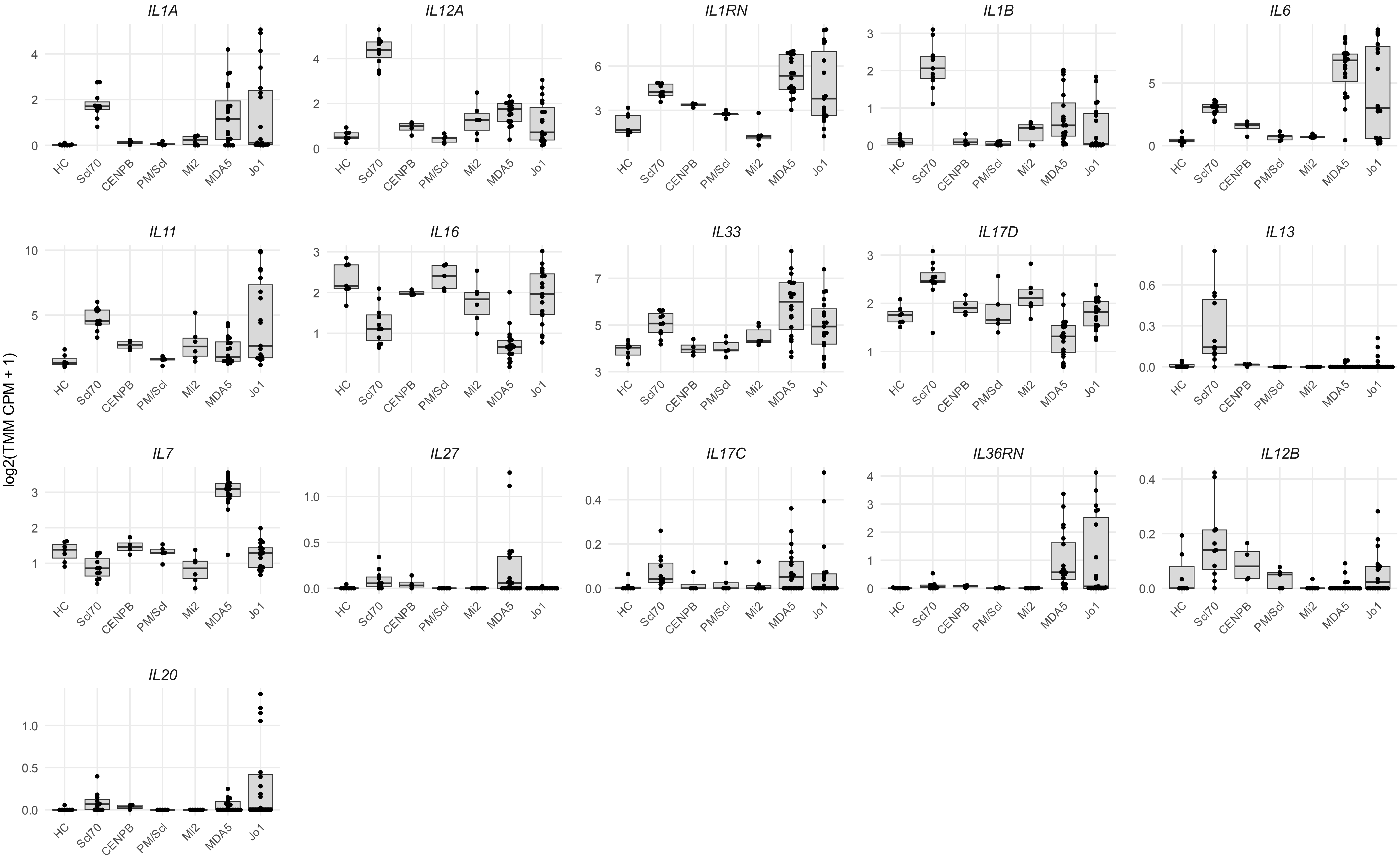



Tested and did not meet BH q < 0.05 versus healthy control: CXCL8, IL10, IL15, IL17B, IL18, IL19, IL23A, IL24, IL32, IL34, IL36B, IL36G, IL37, IL5.
Excluded before testing: IL17A, IL17F, IL1F10, IL2, IL21, IL22, IL25, IL26, IL3, IL31, IL36A, IL4, IL9.

**Supplementary Figure S4.** Interleukin receptor expression in fibroblasts. Receptor genes meeting q<0.05 in the anti-Scl70 versus healthy-control comparison are shown across all immunoglobulin groups. Each point represents one culture.

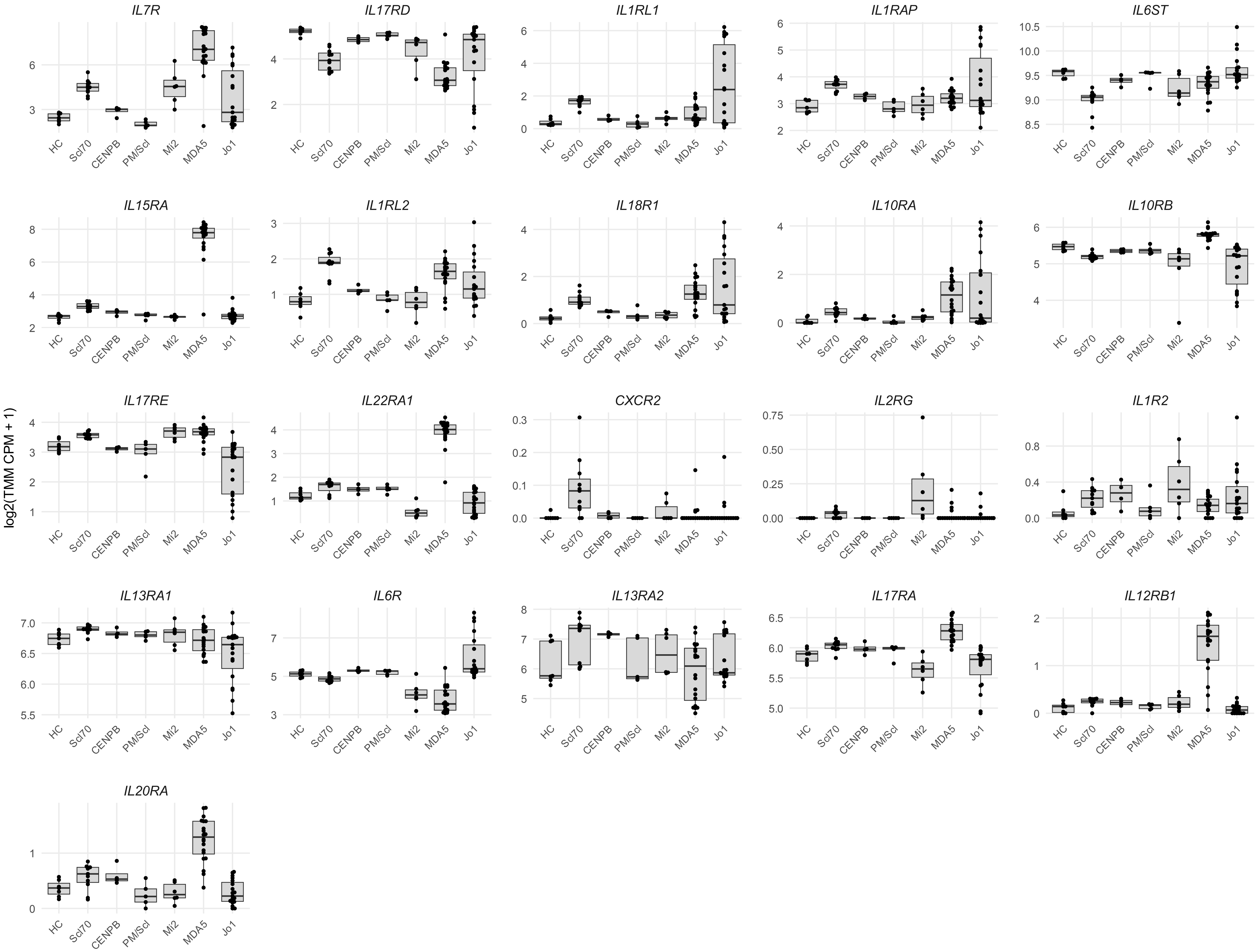


Tested and did not meet BH q < 0.05 versus healthy control: IL11RA, IL17RB, IL17RC, IL1R1, IL1RAPL1, IL20RB, IL21R, IL27RA, IL2RB, IL31RA, IL4R, IL5RA.
Excluded before testing: CXCR1, IL12RB2, IL18RAP, IL1RAPL2, IL22RA2, IL2RA, IL3RA, IL9R.

**Supplementary Figure S5.** Chemokine ligand expression in fibroblasts. Chemokine genes meeting q<0.05 in the anti-Scl70 versus healthy-control comparison are shown across all immunoglobulin groups. Each point represents one culture.

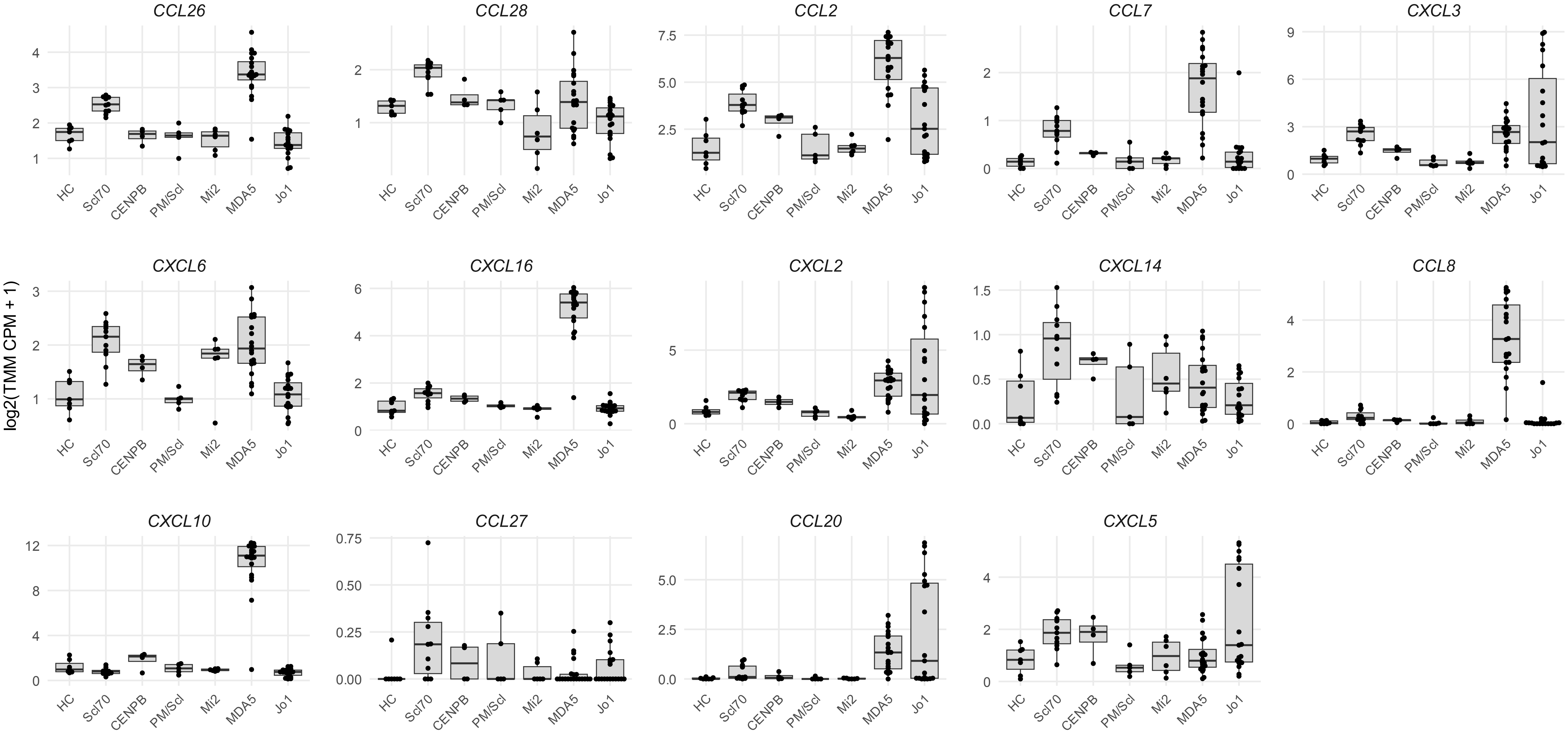


Tested and did not meet BH q < 0.05 versus healthy control: CCL13, CCL15, CCL18, CCL19, CCL24, CCL3, CCL3L3, CCL4, CCL4L2, CCL5, CX3CL1, CXCL1, CXCL11, CXCL12, CXCL13, CXCL8, CXCL9. Excluded before testing: CCL1, CCL11, CCL14, CCL16, CCL17, CCL21, CCL22, CCL23, CCL25, CCL3L1, CCL4L1, CXCL17, XCL1, XCL2.

**Supplementary Figure S6.** Chemokine receptor expression in fibroblasts. Receptor genes meeting $q<0.05$ in the anti-Scl70 versus healthy-control comparison are shown across all immunoglobulin groups. Each point represents one culture.

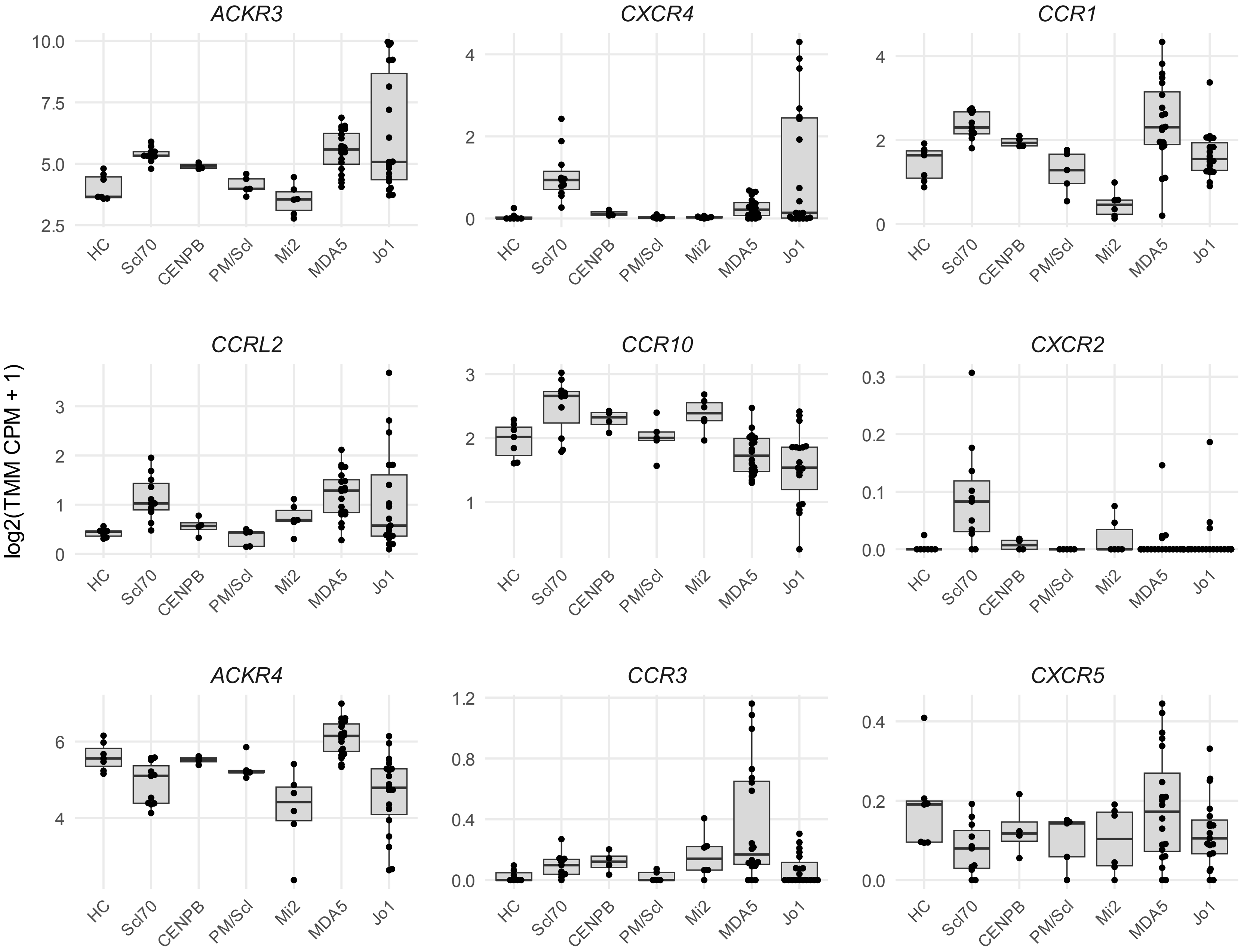



Tested and did not meet BH $q < 0.05$ versus healthy control: ACKR1, ACKR2, CCR2, CCR4, CCR6, CCR7, CX3CR1, XCR1. Excluded before testing: CCR5, CCR8, CCR9, CXCR1, CXCR3, CXCR6.

**Supplementary Figure S7.** TNF superfamily ligand expression in fibroblasts. Ligand genes meeting $q<0.05$ in the anti-Scl70 versus healthy-control comparison are shown across all immunoglobulin groups. Each point represents one culture.

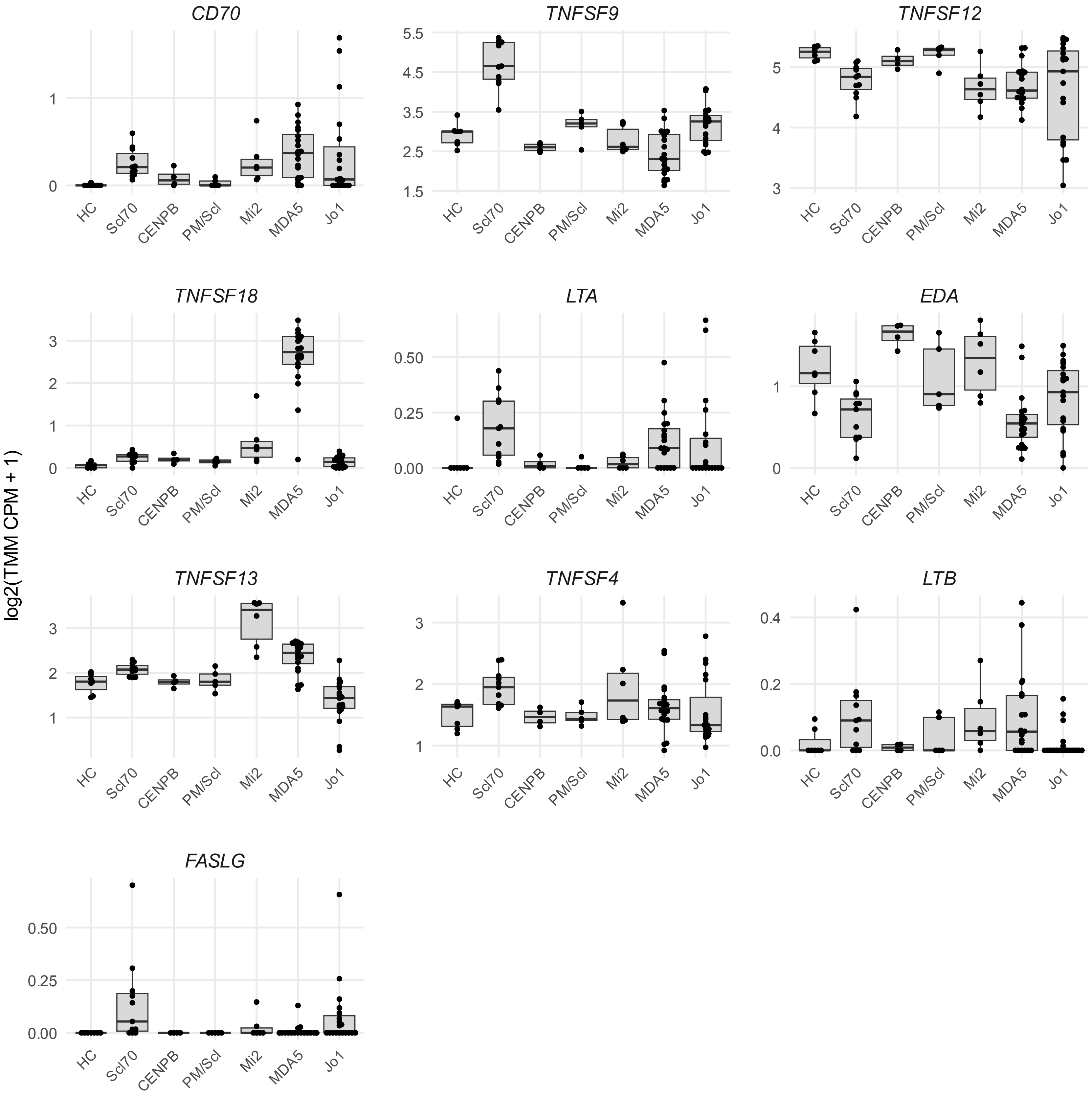



Tested and did not meet BH $q < 0.05$ versus healthy control: TNF, TNFSF10, TNFSF13B, TNFSF14, TNFSF15, TNFSF8. Excluded before testing: CD40LG, TNFSF11.

**Supplementary Figure S8.** TNF receptor superfamily expression in fibroblasts. Receptor genes meeting q<0.05 in the anti-Scl70 versus healthy-control comparison are shown across all immunoglobulin groups. Each point represents one culture.

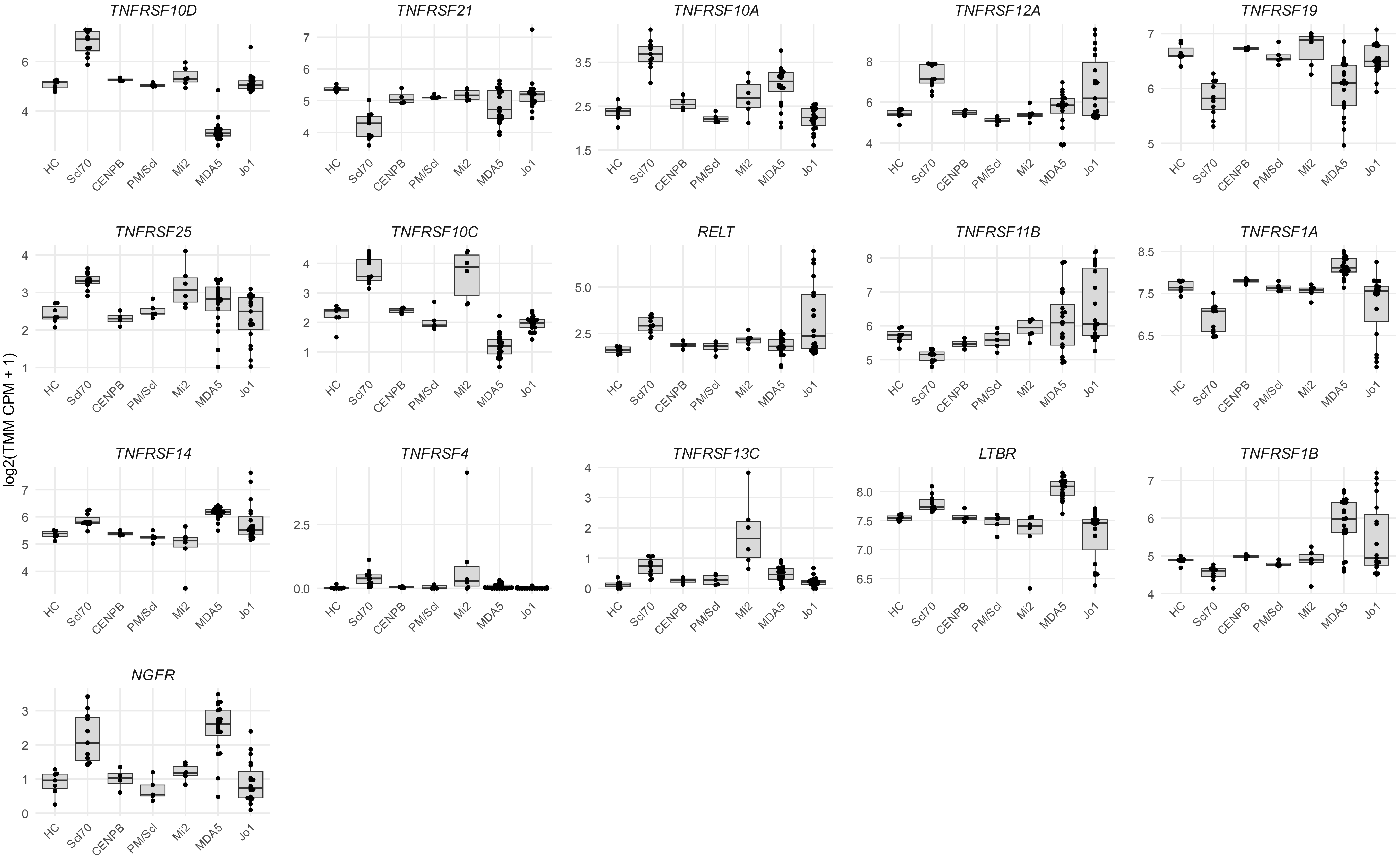


Tested and did not meet BH q < 0.05 versus healthy control: CD27, CD40, EDA2R, EDAR, FAS, TNFRSF10B, TNFRSF11A, TNFRSF17, TNFRSF18, TNFRSF6B, TNFRSF8, TNFRSF9. Excluded before testing: TNFRSF13B.

**Supplementary Figure S9.** Interferon ligand expression in fibroblasts. Type I, II and III interferon genes are shown across all immunoglobulin groups, including genes with low or undetectable expression. Each point represents one culture.

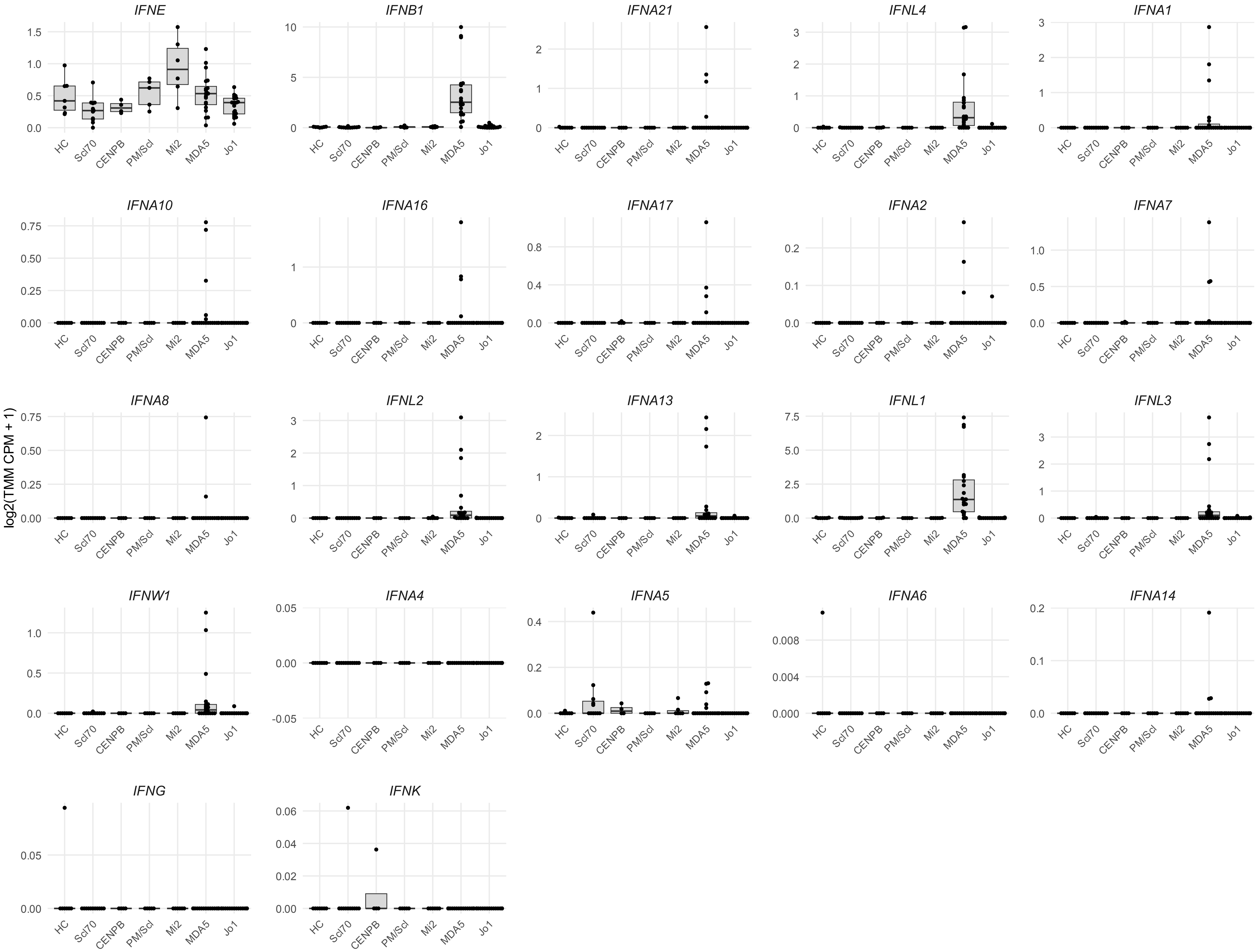



Tested and did not meet BH $q < 0.05$ versus healthy control: IFNA1, IFNA2, IFNA7, IFNA8, IFNA10, IFNA13, IFNA16, IFNA17, IFNA21, IFNB1, IFNE, IFNL1, IFNL2, IFNL3, IFNL4, IFNW1. Excluded before testing and shown for context: IFNA4, IFNA5, IFNA6, IFNA14, IFNG, IFNK.

**Supplementary Figure S10.** Interferon receptor expression in fibroblasts. The five receptor genes are shown across all immunoglobulin groups. Each point represents one culture.

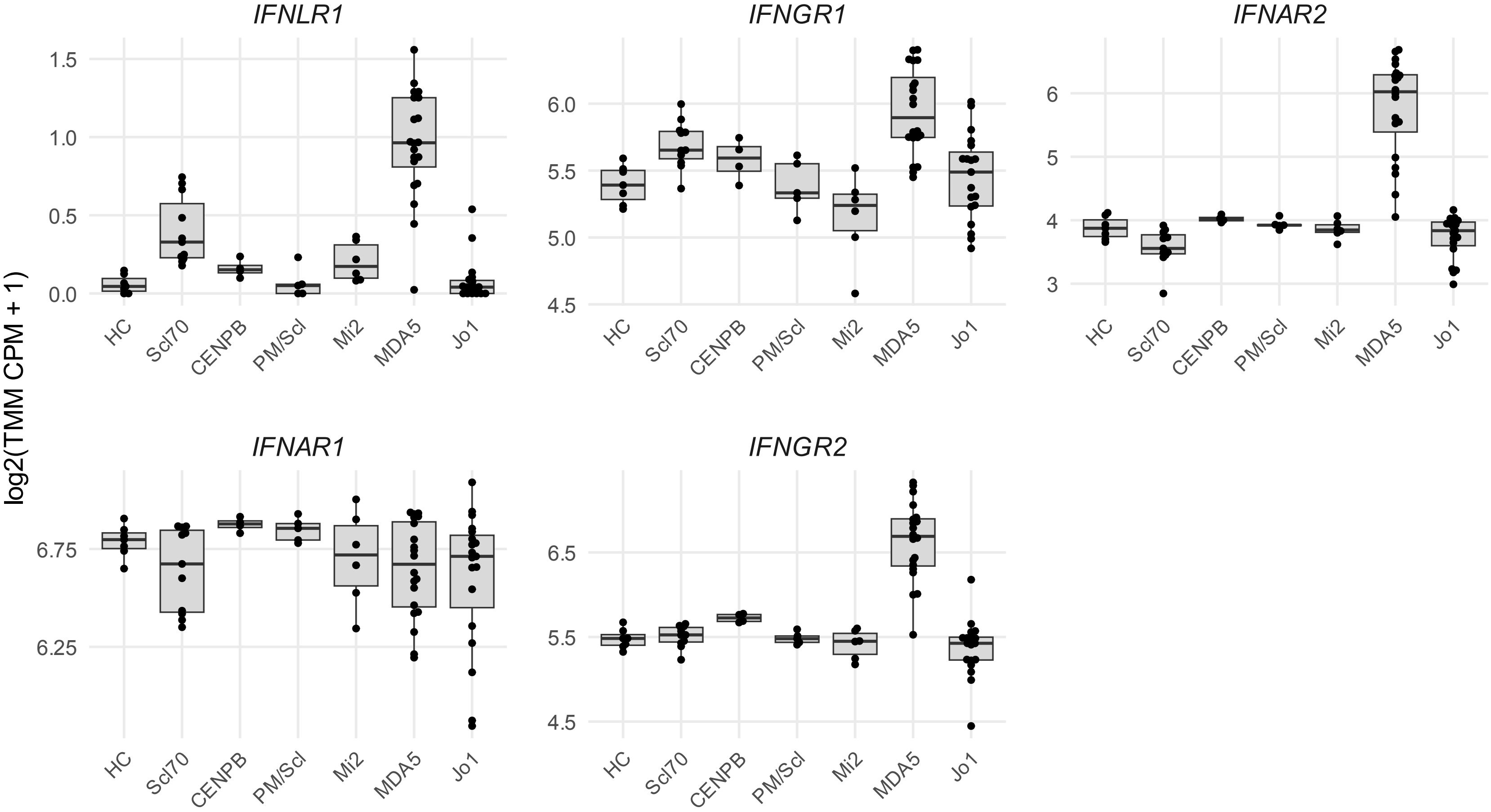


Tested and did not meet BH $q < 0.05$ versus healthy control: IFNAR1, IFNGR2.

**Supplementary Figure S11.** TGF-β ligands and receptors in fibroblasts. The three TGF-β ligand genes (A) and three receptor genes (B) are shown across all immunoglobulin groups. Each point represents one culture.

### A TGF-β ligands

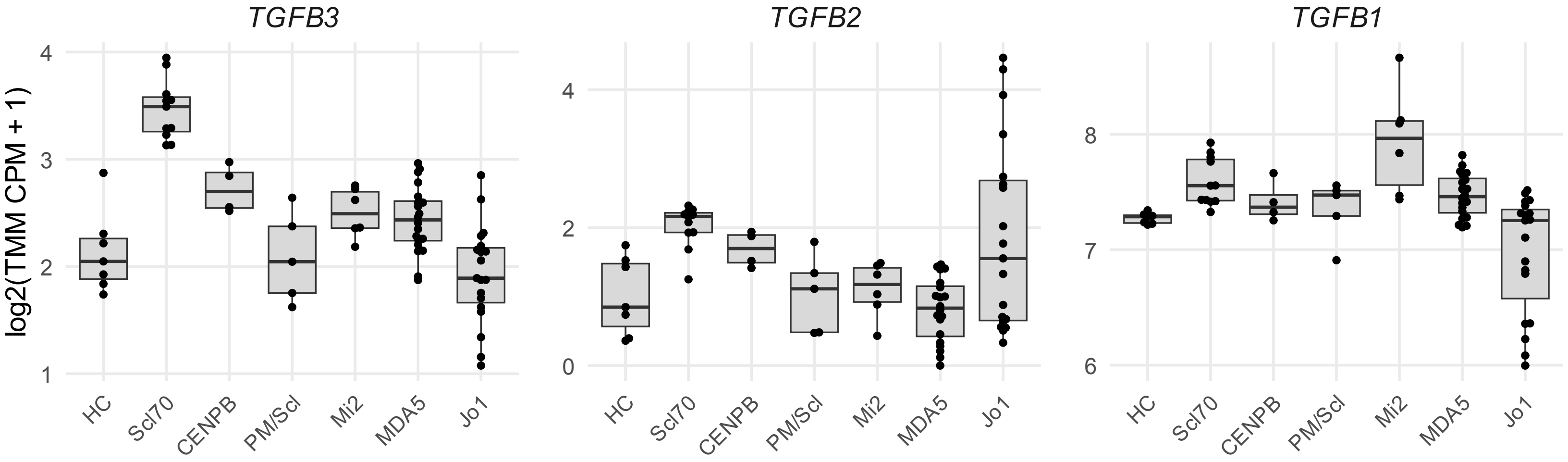


### B TGF-β receptors

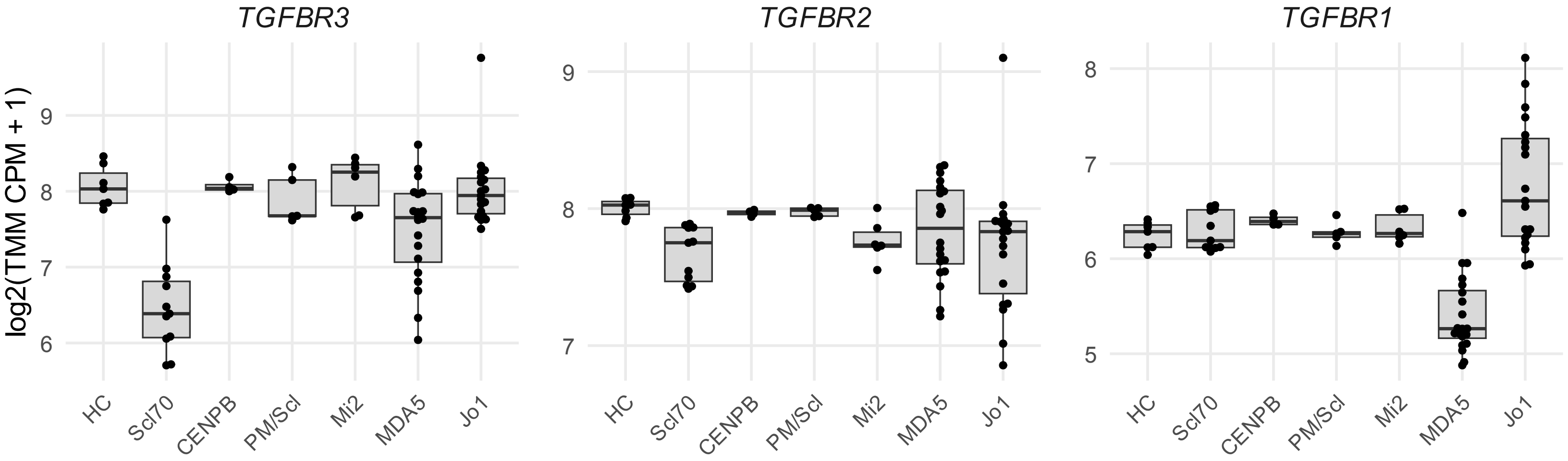


Tested and did not meet BH $q < 0.05$ versus healthy control: TGFBR1.

**Supplementary Figure S12.** HLA expression in fibroblasts. Selected class I and class II HLA genes are shown across all immunoglobulin groups. Each point represents one culture.

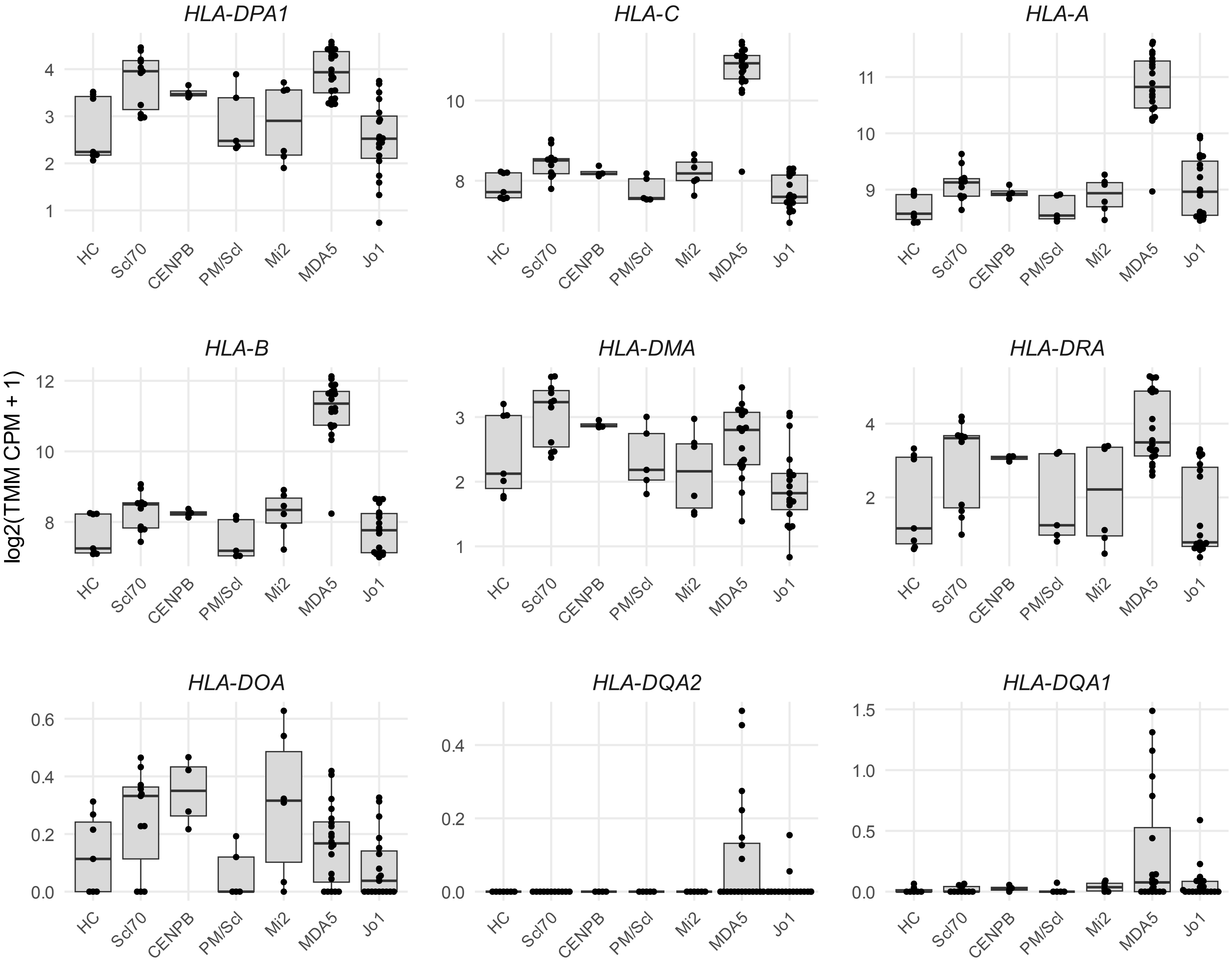



Tested and did not meet BH $q < 0.05$ versus healthy control: HLA-DOA, HLA-DQA1, HLA-DQA2.

**Supplementary Figure S13.** Fibroblast-responsive genes shared with primary skeletal myoblasts. The 25 leading upregulated (A) and 25 leading downregulated (B) fibroblast genes that also differed in myoblasts at either time point are shown for fibroblasts and for myoblasts at 24 and 72 hours. Genes follow the fibroblast P-value order. Colors show relative expression within each cohort, with samples clustered within immunoglobulin groups.

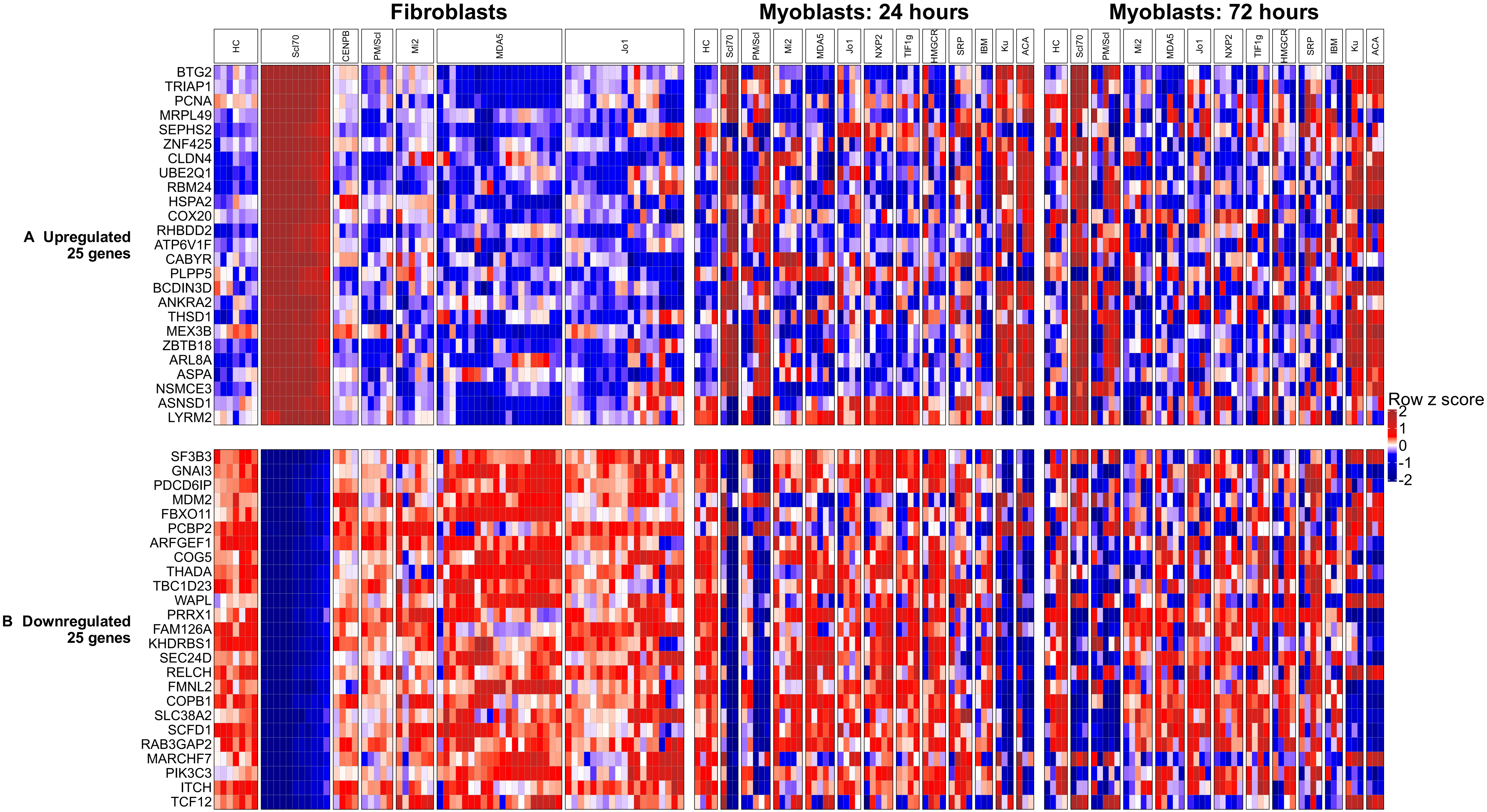

**Supplementary Table S1.** Immunoglobulin preparations in the primary fibroblast cohort. Counts give the number of individuals contributing immunoglobulin to each group.

| Immunoglobulin group | Samples |
| --- | --- |
| Healthy control (HC) | 7 |
| Anti-Scl70 | 11 |
| Anti-CENPB | 4 |
| Anti-PM/Scl | 5 |
| Anti-Mi2 | 6 |
| Anti-MDA5 | 20 |
| Anti-Jo1 | 19 |

**Supplementary Table S2.** Differentially expressed genes in fibroblasts receiving anti-Scl70-positive immunoglobulin compared with all other preparations. Genes are ranked by P value. $Log_2$ fold changes and adjusted P values are also given for the comparison with healthy controls.

| Rank | Gene identifier | Versus all log2FC | Versus all q value | Versus healthy log2FC | Versus healthy q value |
| --- | --- | --- | --- | --- | --- |
| 1 | ENSG00000286191.1 | 6.42 | $1.1×10^{-33}$ | 6.78 | $1.6×10^{-8}$ |
| 2 | MAB21L1 | 2.50 | $1.1×10^{-33}$ | 2.35 | $8.9×10^{-8}$ |
| 3 | FCRLA | 2.42 | $6.3×10^{-31}$ | 2.40 | $1.7×10^{-6}$ |
| 4 | EID2B | 2.20 | $1.2×10^{-30}$ | 2.26 | $8.1×10^{-8}$ |
| 5 | BTG2 | 3.59 | $1.2×10^{-30}$ | 3.25 | $2.4×10^{-9}$ |
| 6 | TRIAP1 | 2.36 | $1.2×10^{-30}$ | 2.18 | $2.3×10^{-8}$ |
| 7 | ENSG00000286656.1 | 3.82 | $1.1×10^{-28}$ | 3.94 | $1.6×10^{-5}$ |
| 8 | ENSG00000279259.1 | 3.64 | $5.1×10^{-27}$ | 3.41 | $5.6×10^{-6}$ |
| 9 | UNC5B-AS1 | 3.87 | $1.5×10^{-26}$ | 4.00 | $6.2×10^{-7}$ |
| 10 | TREM2 | 5.60 | $1.3×10^{-25}$ | 6.28 | $6.2×10^{-9}$ |
| 11 | PCNA | 2.33 | $1.3×10^{-25}$ | 1.84 | $2.6×10^{-8}$ |
| 12 | ALDH1B1 | 2.40 | $1.8×10^{-25}$ | 2.07 | $5.1×10^{-7}$ |
| 13 | CHCHD7 | 2.09 | $1.9×10^{-25}$ | 2.31 | $3.7×10^{-8}$ |
| 14 | LRATD1 | 2.82 | $1.9×10^{-25}$ | 2.35 | $7.0×10^{-8}$ |
| 15 | MRPL49 | 1.25 | $1.9×10^{-25}$ | 1.20 | $1.2×10^{-7}$ |
| 16 | ENSG00000279253.1 | 2.12 | $9.0×10^{-25}$ | 2.04 | $1.2×10^{-7}$ |
| 17 | ASIC3 | 2.81 | $1.0×10^{-24}$ | 2.84 | $3.0×10^{-6}$ |
| 18 | PRODH | 5.69 | $1.2×10^{-24}$ | 4.72 | $7.4×10^{-7}$ |
| 19 | POU3F1 | 6.00 | $1.4×10^{-24}$ | 6.08 | $3.2×10^{-6}$ |
| 20 | SEPHS2 | 2.00 | $2.1×10^{-24}$ | 2.04 | $9.2×10^{-7}$ |
| 21 | ZNF425 | 2.17 | $2.3×10^{-24}$ | 2.00 | $2.9×10^{-8}$ |
| 22 | NSUN5P1 | 1.61 | $2.6×10^{-24}$ | 1.68 | $3.5×10^{-8}$ |
| 23 | ENSG00000224934.6 | 2.64 | $3.3×10^{-24}$ | 2.77 | $3.0×10^{-6}$ |
| 24 | CLDN4 | 2.89 | $3.6×10^{-24}$ | 2.97 | $5.1×10^{-6}$ |
| 25 | EID2 | 1.55 | $6.5×10^{-24}$ | 1.72 | $1.5×10^{-7}$ |
| 26 | LRATD2 | 4.90 | $7.2×10^{-24}$ | 6.07 | $4.3×10^{-6}$ |
| 27 | FAM229A | 1.95 | $7.7×10^{-24}$ | 2.27 | $1.7×10^{-6}$ |
| 28 | UBE2Q1 | 1.24 | $9.4×10^{-24}$ | 1.34 | $1.0×10^{-6}$ |
| 29 | ZNF213 | 1.79 | $1.1×10^{-23}$ | 1.68 | $2.6×10^{-6}$ |
| 30 | PIM2 | 2.52 | $1.3×10^{-23}$ | 2.39 | $1.6×10^{-8}$ |
| 31 | RBM24 | 2.74 | $2.2×10^{-23}$ | 2.98 | $1.8×10^{-7}$ |
| 32 | CYP3A7 | 5.90 | $2.2×10^{-23}$ | 6.03 | $2.9×10^{-6}$ |
| 33 | GUCA1B | 2.97 | $3.5×10^{-23}$ | 3.26 | $1.6×10^{-5}$ |
| 34 | SOCS4 | 1.54 | $3.7×10^{-23}$ | 1.39 | $1.6×10^{-8}$ |
| 35 | HSPA2 | 2.43 | $3.7×10^{-23}$ | 2.21 | $1.6×10^{-8}$ |
| 36 | COX20 | 1.32 | $4.4×10^{-23}$ | 1.22 | $5.5×10^{-8}$ |
| 37 | SF3B3 | -0.98 | $4.4×10^{-23}$ | -0.99 | $3.0×10^{-7}$ |
| 38 | C15ORF40 | 0.93 | $4.4×10^{-23}$ | 0.99 | $4.3×10^{-7}$ |
| 39 | RHBDD2 | 1.22 | $4.9×10^{-23}$ | 1.37 | $1.8×10^{-6}$ |
| 40 | ENSG00000261578.1 | 3.29 | $5.2×10^{-23}$ | 3.68 | $2.5×10^{-4}$ |
| 41 | TWIST2 | -2.95 | $6.2×10^{-23}$ | -2.65 | $1.6×10^{-7}$ |
| 42 | SPEF1 | 4.47 | $7.3×10^{-23}$ | 4.51 | $3.4×10^{-4}$ |
| 43 | C10ORF95-AS1 | 2.45 | $8.0×10^{-23}$ | 2.41 | $3.0×10^{-7}$ |
| 44 | ENSG00000286570.1 | 5.45 | $8.2×10^{-23}$ | 4.05 | $1.3×10^{-5}$ |
| 45 | NME1-NME2 | 2.35 | $8.2×10^{-23}$ | 2.00 | $2.1×10^{-6}$ |
| 46 | PYURF | 0.96 | $9.5×10^{-23}$ | 0.88 | $2.4×10^{-6}$ |
| 47 | TLCD1 | 2.08 | $1.1×10^{-22}$ | 1.65 | $4.1×10^{-7}$ |

| Rank | Gene identifier | Versus all log2FC | Versus all q value | Versus healthy log2FC | Versus healthy q value |
| --- | --- | --- | --- | --- | --- |
| 48 | ALOX12-AS1 | 1.63 | $1.2×10^{-22}$ | 1.61 | $2.2×10^{-6}$ |
| 49 | ENSG00000262089.1 | 2.58 | $1.3×10^{-22}$ | 3.12 | $3.5×10^{-7}$ |
| 50 | IDI2 | 4.68 | $1.3×10^{-22}$ | 5.23 | $6.3×10^{-7}$ |
| 51 | SERTAD1 | 2.71 | $1.5×10^{-22}$ | 3.19 | $6.0×10^{-8}$ |
| 52 | LEAP2 | 4.53 | $1.6×10^{-22}$ | 5.52 | $3.2×10^{-6}$ |
| 53 | OGFOD2 | 1.28 | $2.6×10^{-22}$ | 1.27 | $1.0×10^{-6}$ |
| 54 | CHD2 | -2.51 | $2.6×10^{-22}$ | -2.17 | $3.9×10^{-8}$ |
| 55 | HPX | 2.70 | $2.7×10^{-22}$ | 3.29 | $2.4×10^{-6}$ |
| 56 | SCOC | 1.00 | $2.8×10^{-22}$ | 0.89 | $9.2×10^{-7}$ |
| 57 | NECTIN4 | 4.80 | $3.0×10^{-22}$ | 6.23 | $1.8×10^{-7}$ |
| 58 | ENSG00000280422.1 | 4.85 | $3.4×10^{-22}$ | 5.09 | $1.5×10^{-5}$ |
| 59 | ATP6V1F | 1.31 | $6.4×10^{-22}$ | 1.24 | $2.5×10^{-6}$ |
| 60 | CABYR | 1.88 | $7.8×10^{-22}$ | 1.72 | $2.0×10^{-8}$ |
| 61 | SLC52A1 | 4.32 | $8.1×10^{-22}$ | 3.25 | $7.2×10^{-8}$ |
| 62 | PLPP5 | 1.28 | $1.1×10^{-21}$ | 1.19 | $8.5×10^{-6}$ |
| 63 | BCDIN3D | 1.33 | $1.1×10^{-21}$ | 1.24 | $3.3×10^{-6}$ |
| 64 | ANKRA2 | 1.11 | $1.2×10^{-21}$ | 1.04 | $8.1×10^{-8}$ |
| 65 | IL12A | 4.15 | $1.3×10^{-21}$ | 5.27 | $1.2×10^{-6}$ |
| 66 | THSD1 | 1.63 | $1.8×10^{-21}$ | 1.80 | $4.0×10^{-7}$ |
| 67 | LAMB2P1 | 3.78 | $1.9×10^{-21}$ | 3.29 | $5.7×10^{-6}$ |
| 68 | LINC00324 | 3.44 | $1.9×10^{-21}$ | 2.89 | $4.1×10^{-7}$ |
| 69 | MEX3B | 2.74 | $1.9×10^{-21}$ | 1.93 | $9.7×10^{-8}$ |
| 70 | CEL | 2.39 | $1.9×10^{-21}$ | 2.31 | $1.1×10^{-5}$ |
| 71 | HYAL3 | 1.88 | $2.0×10^{-21}$ | 1.74 | $3.6×10^{-6}$ |
| 72 | ZBTB18 | 1.52 | $2.0×10^{-21}$ | 1.55 | $2.8×10^{-6}$ |
| 73 | LINC00667 | 1.28 | $2.1×10^{-21}$ | 1.00 | $1.7×10^{-6}$ |
| 74 | CSNK1A1 | -1.06 | $2.3×10^{-21}$ | -1.06 | $9.2×10^{-7}$ |
| 75 | ARL8A | 1.09 | $2.3×10^{-21}$ | 1.21 | $3.4×10^{-7}$ |
| 76 | GPR179 | 5.08 | $2.7×10^{-21}$ | 5.61 | $1.5×10^{-6}$ |
| 77 | ASPA | 2.01 | $2.9×10^{-21}$ | 2.00 | $2.5×10^{-7}$ |
| 78 | POPDC2 | 3.16 | $3.1×10^{-21}$ | 3.08 | $2.8×10^{-5}$ |
| 79 | ENSG00000278041.1 | 5.33 | $3.2×10^{-21}$ | 5.91 | $7.2×10^{-8}$ |
| 80 | LCE1C | 5.36 | $3.8×10^{-21}$ | 5.46 | $1.3×10^{-4}$ |
| 81 | NCBP2AS2 | 1.39 | $4.7×10^{-21}$ | 1.52 | $9.6×10^{-6}$ |
| 82 | LRWD1 | 1.44 | $5.1×10^{-21}$ | 1.41 | $2.7×10^{-6}$ |
| 83 | NCBP2 | 1.22 | $5.2×10^{-21}$ | 1.13 | $4.5×10^{-7}$ |
| 84 | OPA3 | 0.95 | $5.2×10^{-21}$ | 1.03 | $1.6×10^{-7}$ |
| 85 | NSMCE3 | 1.50 | $5.7×10^{-21}$ | 1.56 | $1.2×10^{-7}$ |
| 86 | PKP1 | 3.68 | $5.9×10^{-21}$ | 4.19 | $2.4×10^{-6}$ |
| 87 | ENSG00000248206.2 | 4.87 | $7.5×10^{-21}$ | 5.35 | $9.4×10^{-7}$ |
| 88 | ASNSD1 | 1.17 | $8.9×10^{-21}$ | 1.03 | $4.2×10^{-7}$ |
| 89 | HMGN1P26 | 3.94 | $1.0×10^{-20}$ | 4.20 | $4.0×10^{-6}$ |
| 90 | GDF15 | 5.76 | $1.2×10^{-20}$ | 5.64 | $7.0×10^{-8}$ |
| 91 | ENSG00000275329.1 | 4.74 | $1.3×10^{-20}$ | 4.80 | $1.1×10^{-5}$ |
| 92 | LYRM2 | 0.92 | $1.4×10^{-20}$ | 0.84 | $2.4×10^{-7}$ |
| 93 | LY6G5B | 2.16 | $1.4×10^{-20}$ | 2.50 | $9.5×10^{-7}$ |
| 94 | KRT17 | 4.48 | $1.4×10^{-20}$ | 4.40 | $2.3×10^{-5}$ |
| 95 | ANKRD28 | -1.79 | $1.4×10^{-20}$ | -1.62 | $1.1×10^{-5}$ |
| 96 | LDB3 | 4.29 | $1.4×10^{-20}$ | 3.69 | $8.8×10^{-6}$ |
| 97 | ENSG00000179066.8 | 4.28 | $1.4×10^{-20}$ | 4.79 | $1.9×10^{-6}$ |

| Rank | Gene identifier | Versus all log2FC | Versus all q value | Versus healthy log2FC | Versus healthy q value |
| --- | --- | --- | --- | --- | --- |
| 98 | TMEM128 | 1.17 | $1.7×10^{-20}$ | 1.28 | $6.4×10^{-6}$ |
| 99 | C12ORF73 | 1.54 | $1.8×10^{-20}$ | 1.60 | $5.9×10^{-7}$ |
| 100 | ENSG00000268573.1 | 2.60 | $2.0×10^{-20}$ | 2.05 | $3.9×10^{-6}$ |
| 101 | PLIN1 | 4.03 | $2.0×10^{-20}$ | 3.90 | $9.1×10^{-6}$ |
| 102 | P2RY1 | 2.26 | $2.2×10^{-20}$ | 2.53 | $4.8×10^{-8}$ |
| 103 | POLR2K | 1.19 | $2.3×10^{-20}$ | 1.29 | $5.7×10^{-7}$ |
| 104 | MTRF1L | 0.78 | $2.8×10^{-20}$ | 0.79 | $1.8×10^{-6}$ |
| 105 | CDKN2B | 2.58 | $2.9×10^{-20}$ | 2.82 | $7.3×10^{-8}$ |
| 106 | SOWAHC | 1.17 | $3.1×10^{-20}$ | 1.09 | $3.5×10^{-6}$ |
| 107 | KMT2E | -1.58 | $3.1×10^{-20}$ | -1.56 | $7.9×10^{-7}$ |
| 108 | ENSG00000286339.1 | 4.68 | $3.4×10^{-20}$ | 3.76 | $1.3×10^{-5}$ |
| 109 | GNAI3 | -1.01 | $3.7×10^{-20}$ | -1.02 | $1.9×10^{-6}$ |
| 110 | ENGASE | 1.13 | $3.8×10^{-20}$ | 1.18 | $1.7×10^{-7}$ |
| 111 | CNBD2 | 2.46 | $4.4×10^{-20}$ | 2.05 | $3.3×10^{-6}$ |
| 112 | ZNF574 | 1.37 | $4.7×10^{-20}$ | 1.51 | $2.5×10^{-6}$ |
| 113 | ADO | 1.75 | $4.9×10^{-20}$ | 1.93 | $1.6×10^{-7}$ |
| 114 | LINC02412 | 5.07 | $5.2×10^{-20}$ | 5.11 | $1.7×10^{-5}$ |
| 115 | FAM219B | 1.54 | $5.6×10^{-20}$ | 1.31 | $1.6×10^{-8}$ |
| 116 | DDN | 5.03 | $5.8×10^{-20}$ | 5.37 | $3.0×10^{-4}$ |
| 117 | SDCCAG8 | -1.11 | $6.9×10^{-20}$ | -1.16 | $1.0×10^{-6}$ |
| 118 | MRPL38 | 0.90 | $7.1×10^{-20}$ | 0.87 | $2.8×10^{-5}$ |
| 119 | USP34-DT | 1.62 | $7.4×10^{-20}$ | 1.35 | $8.2×10^{-6}$ |
| 120 | FAM200B | 0.94 | $8.7×10^{-20}$ | 0.92 | $1.8×10^{-7}$ |
| 121 | SUPT7L | 0.71 | $8.9×10^{-20}$ | 0.79 | $2.5×10^{-7}$ |
| 122 | C1ORF53 | 1.70 | $9.0×10^{-20}$ | 1.61 | $1.3×10^{-5}$ |
| 123 | PDCD6IP | -0.84 | $9.0×10^{-20}$ | -0.83 | $1.1×10^{-5}$ |
| 124 | APBA3 | 1.26 | $9.0×10^{-20}$ | 1.35 | $1.1×10^{-6}$ |
| 125 | MDM2 | -1.43 | $9.9×10^{-20}$ | -1.42 | $2.4×10^{-6}$ |
| 126 | MYOM3 | 1.97 | $1.0×10^{-19}$ | 1.82 | $3.0×10^{-5}$ |
| 127 | PLK3 | 1.61 | $1.1×10^{-19}$ | 1.89 | $7.3×10^{-8}$ |
| 128 | HES2 | 2.90 | $1.1×10^{-19}$ | 2.47 | $5.1×10^{-7}$ |
| 129 | ENSG00000289554.1 | 1.77 | $1.1×10^{-19}$ | 1.97 | $6.2×10^{-6}$ |
| 130 | HOXC13 | 3.14 | $1.2×10^{-19}$ | 4.02 | $1.2×10^{-5}$ |
| 131 | TAF7L | 3.91 | $1.2×10^{-19}$ | 3.50 | $2.3×10^{-7}$ |
| 132 | SMG8 | 1.05 | $1.2×10^{-19}$ | 1.08 | $2.0×10^{-6}$ |
| 133 | MRPL57 | 1.20 | $1.2×10^{-19}$ | 1.06 | $1.3×10^{-6}$ |
| 134 | PARTICL | 2.02 | $1.2×10^{-19}$ | 1.92 | $2.3×10^{-6}$ |
| 135 | B4GALT3 | 1.31 | $1.4×10^{-19}$ | 1.28 | $4.4×10^{-6}$ |
| 136 | KIAA1191 | 0.72 | $1.5×10^{-19}$ | 0.75 | $3.0×10^{-7}$ |
| 137 | ZNF213-AS1 | 1.38 | $1.6×10^{-19}$ | 1.14 | $7.3×10^{-7}$ |
| 138 | PGBD2 | 1.48 | $1.6×10^{-19}$ | 1.43 | $2.4×10^{-7}$ |
| 139 | ENSG00000255847.5 | 3.96 | $1.6×10^{-19}$ | 4.24 | $7.8×10^{-7}$ |
| 140 | MAN1B1-DT | 1.86 | $1.6×10^{-19}$ | 1.72 | $6.8×10^{-6}$ |
| 141 | S1PR1 | 2.47 | $1.7×10^{-19}$ | 2.16 | $8.3×10^{-8}$ |
| 142 | RAB33B | 1.22 | $2.3×10^{-19}$ | 0.98 | $3.0×10^{-7}$ |
| 143 | C6ORF226 | 1.19 | $2.3×10^{-19}$ | 1.11 | $4.7×10^{-6}$ |
| 144 | FBXO11 | -1.19 | $2.8×10^{-19}$ | -1.13 | $1.5×10^{-5}$ |
| 145 | COP1 | -1.35 | $2.9×10^{-19}$ | -1.45 | $4.3×10^{-6}$ |
| 146 | MYOSLID | 3.05 | $3.1×10^{-19}$ | 3.24 | $5.2×10^{-5}$ |
| 147 | UBAP2L | -1.31 | $3.1×10^{-19}$ | -1.27 | $1.7×10^{-5}$ |

| Rank | Gene identifier | Versus all log2FC | Versus all q value | Versus healthy log2FC | Versus healthy q value |
|---|---|---|---|---|---|
| 148 | C1QL3 | 4.19 | $3.1×10^{-19}$ | 5.24 | $4.1×10^{-7}$ |
| 149 | ZNF672 | 1.13 | $3.1×10^{-19}$ | 1.29 | $1.0×10^{-7}$ |
| 150 | ZNF547 | 1.48 | $3.1×10^{-19}$ | 1.60 | $7.6×10^{-7}$ |
| 151 | FOXD2-AS1 | 2.23 | $3.2×10^{-19}$ | 2.29 | $1.7×10^{-5}$ |
| 152 | COA6-AS1 | 2.26 | $3.4×10^{-19}$ | 2.62 | $7.3×10^{-6}$ |
| 153 | TOB1 | 1.38 | $3.5×10^{-19}$ | 1.29 | $7.3×10^{-8}$ |
| 154 | PRKAB1 | 1.00 | $3.5×10^{-19}$ | 1.06 | $1.1×10^{-6}$ |
| 155 | ACAD8 | 1.10 | $3.7×10^{-19}$ | 1.09 | $7.0×10^{-7}$ |
| 156 | MRPS23 | 0.90 | $3.7×10^{-19}$ | 0.91 | $7.9×10^{-6}$ |
| 157 | LY6D | 4.83 | $3.7×10^{-19}$ | 4.77 | $3.8×10^{-6}$ |
| 158 | SPRY3 | 1.50 | $4.2×10^{-19}$ | 1.61 | $7.6×10^{-6}$ |
| 159 | FDXR | 2.78 | $4.5×10^{-19}$ | 2.06 | $4.1×10^{-8}$ |
| 160 | ZGLP1 | 3.49 | $4.5×10^{-19}$ | 4.11 | $4.8×10^{-5}$ |
| 161 | PCBP2 | -1.04 | $4.8×10^{-19}$ | -1.14 | $1.3×10^{-6}$ |
| 162 | SCAND1 | 1.08 | $4.8×10^{-19}$ | 1.03 | $8.1×10^{-6}$ |
| 163 | VPREB3 | 4.73 | $5.0×10^{-19}$ | 5.88 | $1.6×10^{-7}$ |
| 164 | ARFGEF1 | -1.23 | $5.3×10^{-19}$ | -1.35 | $4.6×10^{-6}$ |
| 165 | ENSG00000273729.1 | 2.17 | $5.8×10^{-19}$ | 2.43 | $7.2×10^{-6}$ |
| 166 | AMH | 3.78 | $6.1×10^{-19}$ | 4.18 | $6.5×10^{-5}$ |
| 167 | SFN | 4.77 | $6.2×10^{-19}$ | 4.59 | $7.3×10^{-6}$ |
| 168 | HEXIM1 | 1.60 | $6.4×10^{-19}$ | 1.61 | $6.8×10^{-7}$ |
| 169 | C1ORF116 | 5.26 | $6.7×10^{-19}$ | 6.16 | $4.9×10^{-4}$ |
| 170 | YKT6 | 1.04 | $7.0×10^{-19}$ | 0.91 | $1.4×10^{-5}$ |
| 171 | ENSG00000289011.1 | 4.41 | $7.4×10^{-19}$ | 4.11 | $3.5×10^{-6}$ |
| 172 | KLC2 | 1.48 | $7.6×10^{-19}$ | 1.61 | $2.0×10^{-6}$ |
| 173 | COG5 | -1.08 | $8.4×10^{-19}$ | -1.04 | $1.0×10^{-6}$ |
| 174 | GLIDR | 1.82 | $9.9×10^{-19}$ | 1.91 | $8.4×10^{-7}$ |
| 175 | LINC02352 | 2.98 | $1.0×10^{-18}$ | 2.22 | $8.2×10^{-6}$ |
| 176 | SLC30A1 | 2.08 | $1.0×10^{-18}$ | 2.43 | $3.0×10^{-8}$ |
| 177 | TSSC4 | 1.13 | $1.0×10^{-18}$ | 1.09 | $7.3×10^{-5}$ |
| 178 | PAN3 | -1.24 | $1.1×10^{-18}$ | -1.12 | $1.5×10^{-5}$ |
| 179 | STOX2 | 3.53 | $1.1×10^{-18}$ | 2.81 | $6.8×10^{-6}$ |
| 180 | RBMS1 | -1.38 | $1.1×10^{-18}$ | -1.23 | $1.2×10^{-5}$ |
| 181 | FAM131C | 2.46 | $1.2×10^{-18}$ | 1.88 | $2.9×10^{-6}$ |
| 182 | RPP25L | 1.14 | $1.2×10^{-18}$ | 1.05 | $7.7×10^{-7}$ |
| 183 | SMIM15 | 0.71 | $1.3×10^{-18}$ | 0.65 | $2.3×10^{-6}$ |
| 184 | SLC25A45 | 1.35 | $1.4×10^{-18}$ | 1.48 | $1.7×10^{-6}$ |
| 185 | BLOC1S2 | 0.99 | $1.4×10^{-18}$ | 0.85 | $6.8×10^{-7}$ |
| 186 | NEU3 | 1.50 | $1.4×10^{-18}$ | 1.23 | $2.3×10^{-8}$ |
| 187 | GRIN2C | 5.17 | $1.5×10^{-18}$ | 5.43 | $2.2×10^{-5}$ |
| 188 | PAXIP1-DT | 1.94 | $1.5×10^{-18}$ | 2.08 | $1.3×10^{-6}$ |
| 189 | DCTN6-DT | 2.57 | $1.5×10^{-18}$ | 3.14 | $2.5×10^{-5}$ |
| 190 | ENSG00000272462.4 | 1.81 | $1.5×10^{-18}$ | 1.40 | $1.8×10^{-7}$ |
| 191 | ENSG00000272121.1 | 2.72 | $1.7×10^{-18}$ | 2.56 | $2.7×10^{-5}$ |
| 192 | RRP8 | 0.86 | $1.7×10^{-18}$ | 0.89 | $6.6×10^{-6}$ |
| 193 | C14ORF28 | 1.27 | $1.8×10^{-18}$ | 1.01 | $2.5×10^{-6}$ |
| 194 | ERBIN | -1.55 | $1.9×10^{-18}$ | -1.47 | $2.1×10^{-5}$ |
| 195 | PRSS27 | 2.09 | $2.0×10^{-18}$ | 2.58 | $7.5×10^{-6}$ |
| 196 | RASL11B | 4.22 | $2.1×10^{-18}$ | 4.15 | $3.7×10^{-6}$ |
| 197 | ENSG00000272896.1 | 4.04 | $2.2×10^{-18}$ | 5.72 | $4.7×10^{-6}$ |

| Rank | Gene identifier | Versus all log2FC | Versus all q value | Versus healthy log2FC | Versus healthy q value |
| --- | --- | --- | --- | --- | --- |
| 198 | RFK | 1.33 | $2.2×10^{-18}$ | 1.43 | $1.6×10^{-8}$ |
| 199 | CIPC | 1.56 | $2.3×10^{-18}$ | 1.42 | $1.8×10^{-8}$ |
| 200 | TMEM222 | 1.10 | $2.4×10^{-18}$ | 1.09 | $1.3×10^{-5}$ |
| 201 | CCDC183 | 3.29 | $2.4×10^{-18}$ | 3.47 | $2.9×10^{-5}$ |
| 202 | ULBP2 | 3.04 | $2.5×10^{-18}$ | 3.26 | $1.8×10^{-6}$ |
| 203 | THADA | -1.15 | $2.6×10^{-18}$ | -1.19 | $1.4×10^{-6}$ |
| 204 | TBC1D23 | -0.94 | $2.9×10^{-18}$ | -0.97 | $2.0×10^{-6}$ |
| 205 | C11ORF87 | 3.97 | $2.9×10^{-18}$ | 2.76 | $3.4×10^{-6}$ |
| 206 | HSD3BP5 | 4.94 | $2.9×10^{-18}$ | 5.78 | $2.7×10^{-7}$ |
| 207 | KBTBD6 | 1.32 | $2.9×10^{-18}$ | 1.03 | $1.6×10^{-8}$ |
| 208 | CSNK1D | -1.04 | $3.0×10^{-18}$ | -0.91 | $6.5×10^{-6}$ |
| 209 | TSPYL1 | 0.71 | $3.4×10^{-18}$ | 0.70 | $3.6×10^{-7}$ |
| 210 | ARMC5 | 1.30 | $3.4×10^{-18}$ | 1.51 | $6.8×10^{-7}$ |
| 211 | CRK | -0.87 | $3.6×10^{-18}$ | -0.89 | $1.9×10^{-5}$ |
| 212 | LGALSL | 1.57 | $3.6×10^{-18}$ | 1.79 | $4.5×10^{-6}$ |
| 213 | GRHL3 | 4.32 | $3.7×10^{-18}$ | 4.68 | $6.2×10^{-6}$ |
| 214 | WAPL | -1.10 | $4.1×10^{-18}$ | -0.95 | $2.5×10^{-5}$ |
| 215 | PAQR6 | 2.30 | $5.3×10^{-18}$ | 2.91 | $2.1×10^{-5}$ |
| 216 | ENSG00000275493.2 | 4.26 | $5.6×10^{-18}$ | 3.79 | $2.1×10^{-5}$ |
| 217 | SAC3D1 | 2.02 | $5.7×10^{-18}$ | 1.64 | $2.3×10^{-6}$ |
| 218 | SFSWAP | -0.93 | $5.8×10^{-18}$ | -0.76 | $7.5×10^{-7}$ |
| 219 | NCDN | 0.90 | $5.8×10^{-18}$ | 0.88 | $3.9×10^{-6}$ |
| 220 | SSBP3-AS1 | 4.39 | $5.9×10^{-18}$ | 5.41 | $4.1×10^{-6}$ |
| 221 | SCAMP3 | 0.83 | $5.9×10^{-18}$ | 0.79 | $1.6×10^{-5}$ |
| 222 | ENSG00000262049.1 | 1.68 | $6.0×10^{-18}$ | 1.85 | $1.1×10^{-6}$ |
| 223 | PRRX1 | -1.38 | $6.0×10^{-18}$ | -1.36 | $2.5×10^{-5}$ |
| 224 | RBM15B | 0.94 | $6.1×10^{-18}$ | 0.72 | $6.4×10^{-7}$ |
| 225 | ABT1 | 1.01 | $6.1×10^{-18}$ | 1.01 | $2.1×10^{-5}$ |
| 226 | FGFBP3 | 1.79 | $6.1×10^{-18}$ | 1.88 | $9.1×10^{-7}$ |
| 227 | CDK13 | -1.01 | $6.2×10^{-18}$ | -0.92 | $5.7×10^{-6}$ |
| 228 | FZD9 | 2.62 | $6.5×10^{-18}$ | 2.69 | $6.7×10^{-4}$ |
| 229 | MINCR | 2.07 | $7.0×10^{-18}$ | 1.80 | $1.4×10^{-6}$ |
| 230 | FAM126A | -1.22 | $7.3×10^{-18}$ | -1.36 | $1.6×10^{-6}$ |
| 231 | MIR3677HG | 2.21 | $7.6×10^{-18}$ | 2.52 | $7.9×10^{-6}$ |
| 232 | ENSG00000251246.1 | 5.69 | $8.0×10^{-18}$ | 5.01 | $5.3×10^{-4}$ |
| 233 | PIDD1 | 2.14 | $8.9×10^{-18}$ | 1.65 | $8.1×10^{-7}$ |
| 234 | CCDC43 | 0.72 | $9.4×10^{-18}$ | 0.70 | $9.2×10^{-7}$ |
| 235 | KHDRBS1 | -0.85 | $9.8×10^{-18}$ | -0.93 | $7.4×10^{-7}$ |
| 236 | AGBL3 | 2.02 | $9.9×10^{-18}$ | 1.90 | $1.3×10^{-4}$ |
| 237 | NME7 | -1.25 | $9.9×10^{-18}$ | -1.27 | $5.0×10^{-6}$ |
| 238 | SEC24D | -1.35 | $1.1×10^{-17}$ | -1.28 | $2.9×10^{-6}$ |
| 239 | SPRED1 | -1.14 | $1.1×10^{-17}$ | -1.28 | $3.2×10^{-6}$ |
| 240 | ENSG00000283828.1 | 2.72 | $1.1×10^{-17}$ | 2.44 | $1.8×10^{-5}$ |
| 241 | RPL32P3 | 1.30 | $1.3×10^{-17}$ | 1.47 | $1.4×10^{-6}$ |
| 242 | ENSG00000289440.1 | 2.39 | $1.6×10^{-17}$ | 2.47 | $6.8×10^{-7}$ |
| 243 | KLRC1 | 4.31 | $1.7×10^{-17}$ | 3.63 | $4.8×10^{-5}$ |
| 244 | RABL2A | 1.36 | $1.7×10^{-17}$ | 1.38 | $3.7×10^{-6}$ |
| 245 | TLR5 | 3.51 | $1.7×10^{-17}$ | 2.96 | $2.2×10^{-5}$ |
| 246 | RELCH | -0.96 | $1.8×10^{-17}$ | -1.05 | $9.7×10^{-6}$ |
| 247 | ZC3H4 | -0.99 | $1.8×10^{-17}$ | -0.89 | $5.2×10^{-7}$ |

| Rank | Gene identifier | Versus all log2FC | Versus all q value | Versus healthy log2FC | Versus healthy q value |
|---|---|---|---|---|---|
| 248 | SIRT4 | 2.07 | $2.0×10^{-17}$ | 1.87 | $3.2×10^{-5}$ |
| 249 | C16ORF87 | 1.14 | $2.0×10^{-17}$ | 1.11 | $2.2×10^{-6}$ |
| 250 | NSUN5P2 | 1.18 | $2.1×10^{-17}$ | 1.38 | $2.6×10^{-6}$ |
| 251 | USP29 | 4.06 | $2.1×10^{-17}$ | 4.04 | $8.1×10^{-6}$ |
| 252 | TNFSF9 | 2.08 | $2.1×10^{-17}$ | 1.95 | $1.3×10^{-5}$ |
| 253 | FAM86B3P | 2.12 | $2.1×10^{-17}$ | 2.16 | $6.7×10^{-7}$ |
| 254 | FMNL2 | -1.29 | $2.2×10^{-17}$ | -1.26 | $3.0×10^{-7}$ |
| 255 | ESRRA | 1.25 | $2.3×10^{-17}$ | 1.03 | $4.1×10^{-6}$ |
| 256 | TEAD1 | -1.16 | $2.4×10^{-17}$ | -1.25 | $2.8×10^{-6}$ |
| 257 | COPB1 | -0.90 | $2.4×10^{-17}$ | -0.97 | $8.7×10^{-6}$ |
| 258 | SLC38A2 | -1.51 | $2.5×10^{-17}$ | -1.45 | $3.9×10^{-6}$ |
| 259 | ATF2 | -1.20 | $2.6×10^{-17}$ | -1.08 | $2.9×10^{-5}$ |
| 260 | ZBTB39 | 1.41 | $2.7×10^{-17}$ | 1.69 | $1.2×10^{-7}$ |
| 261 | SCFD1 | -0.80 | $2.7×10^{-17}$ | -0.88 | $1.6×10^{-6}$ |
| 262 | CCDC88A | -1.09 | $2.8×10^{-17}$ | -1.19 | $1.7×10^{-6}$ |
| 263 | RBPJ | -0.98 | $2.8×10^{-17}$ | -1.04 | $3.2×10^{-6}$ |
| 264 | CALML6 | 2.82 | $2.8×10^{-17}$ | 3.12 | $1.0×10^{-5}$ |
| 265 | KRT15 | 2.35 | $3.0×10^{-17}$ | 2.01 | 0.001 |
| 266 | NAP1L5 | 2.42 | $3.3×10^{-17}$ | 2.47 | $4.8×10^{-7}$ |
| 267 | OMG | 4.91 | $3.4×10^{-17}$ | 3.55 | $1.7×10^{-5}$ |
| 268 | MEPCE | 1.48 | $3.4×10^{-17}$ | 1.21 | $7.6×10^{-8}$ |
| 269 | LINC01629 | 4.49 | $3.7×10^{-17}$ | 5.13 | $8.8×10^{-8}$ |
| 270 | RAB3GAP2 | -0.86 | $3.8×10^{-17}$ | -0.88 | $2.6×10^{-5}$ |
| 271 | ENSG00000268049.1 | 1.89 | $3.8×10^{-17}$ | 1.54 | $5.0×10^{-6}$ |
| 272 | MARCHF7 | -1.09 | $4.0×10^{-17}$ | -1.02 | $2.9×10^{-6}$ |
| 273 | PIK3C3 | -1.37 | $4.1×10^{-17}$ | -1.20 | $2.1×10^{-5}$ |
| 274 | ITCH | -0.97 | $4.1×10^{-17}$ | -1.07 | $1.1×10^{-5}$ |
| 275 | TCF12 | -0.88 | $4.6×10^{-17}$ | -0.90 | $9.6×10^{-7}$ |
| 276 | N6AMT1 | 1.10 | $5.0×10^{-17}$ | 1.04 | $5.3×10^{-7}$ |
| 277 | TUSC2 | 1.03 | $5.2×10^{-17}$ | 1.16 | $5.1×10^{-6}$ |
| 278 | ENSG00000273145.1 | 2.46 | $6.3×10^{-17}$ | 2.02 | $6.9×10^{-5}$ |
| 279 | ENSG00000288743.1 | 2.46 | $6.4×10^{-17}$ | 1.54 | $1.2×10^{-4}$ |
| 280 | ENSG00000270996.1 | 4.24 | $6.4×10^{-17}$ | 3.91 | $4.2×10^{-5}$ |
| 281 | RNF115 | -1.01 | $6.4×10^{-17}$ | -0.94 | $1.9×10^{-6}$ |
| 282 | TAF1C | 0.76 | $6.8×10^{-17}$ | 0.90 | $3.4×10^{-8}$ |
| 283 | COPRS | 1.03 | $7.1×10^{-17}$ | 0.82 | $5.9×10^{-5}$ |
| 284 | ENSG00000260777.1 | 3.73 | $7.1×10^{-17}$ | 3.61 | $2.5×10^{-5}$ |
| 285 | ENSG00000288559.1 | 1.80 | $7.1×10^{-17}$ | 1.97 | $5.1×10^{-7}$ |
| 286 | ZNF584 | 1.26 | $7.3×10^{-17}$ | 1.04 | $1.8×10^{-6}$ |
| 287 | C9ORF78 | 0.97 | $7.8×10^{-17}$ | 0.88 | $6.0×10^{-6}$ |
| 288 | BIRC6 | -1.30 | $7.9×10^{-17}$ | -1.22 | $1.7×10^{-4}$ |
| 289 | FLRT3 | 3.71 | $8.0×10^{-17}$ | 3.77 | $1.4×10^{-7}$ |
| 290 | APOBEC3H | 3.32 | $8.0×10^{-17}$ | 3.23 | $2.6×10^{-5}$ |
| 291 | CD44 | -1.05 | $8.0×10^{-17}$ | -0.91 | $2.8×10^{-7}$ |
| 292 | GATAD1 | 0.63 | $8.4×10^{-17}$ | 0.64 | $3.5×10^{-6}$ |
| 293 | UMPS | 1.12 | $8.4×10^{-17}$ | 0.95 | $1.7×10^{-6}$ |
| 294 | IFT20 | 0.99 | $8.4×10^{-17}$ | 0.94 | $4.1×10^{-6}$ |
| 295 | LINC01003 | 1.55 | $8.4×10^{-17}$ | 1.38 | $7.0×10^{-6}$ |
| 296 | SNHG3 | 2.27 | $8.5×10^{-17}$ | 2.38 | $1.6×10^{-8}$ |
| 297 | FETUB | 4.34 | $8.5×10^{-17}$ | 5.12 | $3.1×10^{-6}$ |

| Rank | Gene identifier | Versus all log2FC | Versus all q value | Versus healthy log2FC | Versus healthy q value |
|---|---|---|---|---|---|
| 298 | PDLIM5 | -1.08 | $8.7×10^{-17}$ | -0.96 | $1.3×10^{-7}$ |
| 299 | SLC38A11 | 4.69 | $9.1×10^{-17}$ | 4.69 | $3.9×10^{-5}$ |
| 300 | KCTD13 | 1.46 | $9.2×10^{-17}$ | 1.65 | $2.7×10^{-6}$ |
| 301 | EVI2B | 2.95 | $9.4×10^{-17}$ | 2.71 | $5.2×10^{-7}$ |
| 302 | LEFTY1 | 4.53 | $9.8×10^{-17}$ | 5.52 | $6.1×10^{-6}$ |
| 303 | FEM1A | 1.28 | $9.8×10^{-17}$ | 1.39 | $3.0×10^{-6}$ |
| 304 | ENSG00000279026.1 | 2.67 | $1.0×10^{-16}$ | 2.26 | $2.4×10^{-6}$ |
| 305 | PCBP3-AS1 | 2.79 | $1.0×10^{-16}$ | 2.55 | $5.9×10^{-5}$ |
| 306 | POMGNT1 | 0.66 | $1.0×10^{-16}$ | 0.63 | $1.4×10^{-6}$ |
| 307 | NUDT10 | 2.00 | $1.1×10^{-16}$ | 2.01 | $7.0×10^{-6}$ |
| 308 | ESM1 | 3.20 | $1.1×10^{-16}$ | 3.45 | $1.2×10^{-6}$ |
| 309 | DNAL4 | 1.46 | $1.1×10^{-16}$ | 1.13 | $8.0×10^{-6}$ |
| 310 | ENSG00000231355.1 | 3.70 | $1.2×10^{-16}$ | 3.84 | $1.9×10^{-5}$ |
| 311 | ENSG00000272277.1 | 1.96 | $1.3×10^{-16}$ | 1.97 | $2.9×10^{-4}$ |
| 312 | VPS18 | 0.99 | $1.3×10^{-16}$ | 1.01 | $1.9×10^{-5}$ |
| 313 | NXNL2 | 3.02 | $1.4×10^{-16}$ | 2.87 | $3.8×10^{-7}$ |
| 314 | EXOC8 | 0.82 | $1.4×10^{-16}$ | 1.01 | $5.5×10^{-7}$ |
| 315 | TMEM97 | 2.55 | $1.5×10^{-16}$ | 1.67 | $3.9×10^{-8}$ |
| 316 | LINC01006 | 1.26 | $1.5×10^{-16}$ | 1.00 | $2.4×10^{-6}$ |
| 317 | SLMAP | -0.88 | $1.5×10^{-16}$ | -0.86 | $2.5×10^{-5}$ |
| 318 | ARSI | 2.42 | $1.5×10^{-16}$ | 2.26 | $8.8×10^{-8}$ |
| 319 | SETD5 | -1.16 | $1.5×10^{-16}$ | -0.93 | $4.4×10^{-5}$ |
| 320 | ENSG00000260948.1 | 2.33 | $1.6×10^{-16}$ | 2.46 | $9.2×10^{-7}$ |
| 321 | CSGALNACT2-DT | 2.78 | $1.8×10^{-16}$ | 3.21 | $3.9×10^{-6}$ |
| 322 | NEFL | 2.59 | $1.8×10^{-16}$ | 2.43 | $3.0×10^{-4}$ |
| 323 | NF1 | -1.17 | $2.1×10^{-16}$ | -1.24 | $2.8×10^{-5}$ |
| 324 | AKAP9 | -0.89 | $2.1×10^{-16}$ | -0.91 | $1.9×10^{-5}$ |
| 325 | ENSG00000278952.1 | 4.28 | $2.1×10^{-16}$ | 4.47 | $7.3×10^{-7}$ |
| 326 | DHDH | 3.92 | $2.2×10^{-16}$ | 4.66 | $3.0×10^{-6}$ |
| 327 | FDX2 | 0.94 | $2.2×10^{-16}$ | 1.01 | $2.1×10^{-6}$ |
| 328 | TSPAN5 | -1.18 | $2.2×10^{-16}$ | -1.24 | $5.1×10^{-8}$ |
| 329 | TUSC1 | 1.42 | $2.2×10^{-16}$ | 1.34 | $2.5×10^{-7}$ |
| 330 | TIMM22 | 1.13 | $2.2×10^{-16}$ | 0.95 | $7.5×10^{-5}$ |
| 331 | TMEM41A | 0.87 | $2.2×10^{-16}$ | 0.87 | $2.6×10^{-6}$ |
| 332 | ENSG00000227210.2 | 2.98 | $2.2×10^{-16}$ | 2.82 | $3.9×10^{-6}$ |
| 333 | ARIH1 | -0.91 | $2.3×10^{-16}$ | -0.86 | $1.0×10^{-4}$ |
| 334 | GALK2 | -1.38 | $2.3×10^{-16}$ | -1.30 | $2.8×10^{-6}$ |
| 335 | RTL8A | 0.90 | $2.5×10^{-16}$ | 0.82 | $3.3×10^{-7}$ |
| 336 | CNOT1 | -1.00 | $2.5×10^{-16}$ | -0.96 | $3.8×10^{-6}$ |
| 337 | ZNF638 | -1.12 | $2.5×10^{-16}$ | -1.12 | $1.6×10^{-5}$ |
| 338 | PCNX4 | -0.84 | $2.6×10^{-16}$ | -0.78 | $1.6×10^{-4}$ |
| 339 | TMA7 | 1.01 | $2.6×10^{-16}$ | 1.02 | $2.0×10^{-6}$ |
| 340 | CUL4A | -0.79 | $2.7×10^{-16}$ | -0.80 | $7.6×10^{-6}$ |
| 341 | GRK2 | 1.04 | $2.7×10^{-16}$ | 0.93 | $7.5×10^{-6}$ |
| 342 | POU6F1 | 1.50 | $2.7×10^{-16}$ | 1.32 | $8.1×10^{-8}$ |
| 343 | POLR2H | 0.89 | $2.7×10^{-16}$ | 0.97 | $3.5×10^{-6}$ |
| 344 | ENSG00000266680.1 | 2.92 | $2.7×10^{-16}$ | 2.00 | $1.9×10^{-6}$ |
| 345 | GON7 | 0.83 | $2.8×10^{-16}$ | 0.80 | $4.9×10^{-5}$ |
| 346 | ENSG00000250969.1 | 3.51 | $2.8×10^{-16}$ | 3.70 | $6.7×10^{-5}$ |
| 347 | FHIP1B | 0.93 | $2.8×10^{-16}$ | 0.96 | $3.7×10^{-7}$ |

| Rank | Gene identifier | Versus all log2FC | Versus all q value | Versus healthy log2FC | Versus healthy q value |
| --- | --- | --- | --- | --- | --- |
| 348 | SETD6 | 1.20 | $2.8×10^{-16}$ | 1.30 | $3.2×10^{-7}$ |
| 349 | CLBA1 | 1.20 | $3.1×10^{-16}$ | 1.09 | $1.2×10^{-5}$ |
| 350 | ZNF603P | 4.03 | $3.1×10^{-16}$ | 4.45 | $1.5×10^{-6}$ |
| 351 | UQCR10 | 0.82 | $3.1×10^{-16}$ | 0.79 | $3.7×10^{-5}$ |
| 352 | ALKBH6 | 1.29 | $3.2×10^{-16}$ | 1.00 | $1.8×10^{-5}$ |
| 353 | OTUD3 | 1.67 | $3.3×10^{-16}$ | 1.71 | $3.9×10^{-8}$ |
| 354 | DGKZ | 1.09 | $3.3×10^{-16}$ | 0.80 | $3.7×10^{-6}$ |
| 355 | APPBP2 | -0.86 | $3.6×10^{-16}$ | -0.81 | $1.5×10^{-5}$ |
| 356 | ARHGAP10 | -1.17 | $3.7×10^{-16}$ | -1.24 | $4.2×10^{-7}$ |
| 357 | ABI2 | -0.87 | $3.7×10^{-16}$ | -0.88 | $8.2×10^{-6}$ |
| 358 | ENSG00000285188.1 | 5.71 | $3.7×10^{-16}$ | 5.58 | $5.2×10^{-5}$ |
| 359 | GPR87 | 4.02 | $3.8×10^{-16}$ | 3.41 | $3.1×10^{-5}$ |
| 360 | PYCR2 | 1.13 | $3.9×10^{-16}$ | 1.08 | $9.2×10^{-7}$ |
| 361 | ZNF232-AS1 | 1.93 | $4.0×10^{-16}$ | 1.65 | $4.0×10^{-5}$ |
| 362 | LINC01503 | 2.66 | $4.1×10^{-16}$ | 2.40 | $2.2×10^{-6}$ |
| 363 | CDH24 | 1.11 | $4.2×10^{-16}$ | 0.87 | $4.7×10^{-6}$ |
| 364 | UGP2 | -0.99 | $4.2×10^{-16}$ | -0.96 | $1.5×10^{-7}$ |
| 365 | GALNT4 | 0.91 | $4.8×10^{-16}$ | 0.86 | $1.3×10^{-7}$ |
| 366 | RSRP1 | 1.28 | $4.9×10^{-16}$ | 1.63 | $6.0×10^{-9}$ |
| 367 | STRN3 | -1.11 | $5.1×10^{-16}$ | -1.11 | $9.4×10^{-5}$ |
| 368 | EIF2S3 | -1.08 | $5.2×10^{-16}$ | -1.11 | $1.1×10^{-6}$ |
| 369 | ZNF768 | 1.33 | $5.3×10^{-16}$ | 1.11 | $4.3×10^{-7}$ |
| 370 | ZNF843 | 2.65 | $5.3×10^{-16}$ | 2.15 | $6.4×10^{-5}$ |
| 371 | AP1G1 | -0.86 | $5.4×10^{-16}$ | -0.77 | $3.2×10^{-5}$ |
| 372 | PHIP | -1.00 | $5.4×10^{-16}$ | -1.02 | $1.8×10^{-5}$ |
| 373 | ENSG00000287710.1 | 2.34 | $5.5×10^{-16}$ | 3.46 | $2.3×10^{-6}$ |
| 374 | RASA3 | -1.09 | $5.7×10^{-16}$ | -1.04 | $2.9×10^{-6}$ |
| 375 | MBNL1 | -0.84 | $6.0×10^{-16}$ | -0.96 | $1.0×10^{-6}$ |
| 376 | ZNF407 | -1.35 | $6.2×10^{-16}$ | -1.37 | $7.8×10^{-6}$ |
| 377 | H2BC19P | 1.77 | $6.3×10^{-16}$ | 2.30 | $2.0×10^{-7}$ |
| 378 | NHLH2 | 4.67 | $6.4×10^{-16}$ | 4.11 | $2.2×10^{-5}$ |
| 379 | C1ORF122 | 0.97 | $6.8×10^{-16}$ | 0.83 | $1.0×10^{-4}$ |
| 380 | PGBD4 | 1.53 | $7.6×10^{-16}$ | 1.42 | $2.1×10^{-7}$ |
| 381 | TAOK1 | -1.21 | $8.0×10^{-16}$ | -1.24 | $1.4×10^{-4}$ |
| 382 | USP9X | -1.05 | $8.4×10^{-16}$ | -1.08 | $2.2×10^{-5}$ |
| 383 | ADIPOR1 | 0.73 | $8.4×10^{-16}$ | 0.74 | $3.6×10^{-6}$ |
| 384 | DUX4L50 | 4.33 | $8.8×10^{-16}$ | 3.79 | $4.2×10^{-6}$ |
| 385 | ENSG00000279086.1 | 2.64 | $8.9×10^{-16}$ | 2.65 | $6.2×10^{-5}$ |
| 386 | ARHGAP12 | -1.34 | $9.8×10^{-16}$ | -1.30 | $6.9×10^{-6}$ |
| 387 | ZMIZ1-AS1 | 2.71 | $9.8×10^{-16}$ | 3.01 | $2.9×10^{-6}$ |
| 388 | LINC02078 | 4.27 | $9.8×10^{-16}$ | 4.65 | $5.8×10^{-5}$ |
| 389 | PTPN12 | -1.06 | $1.0×10^{-15}$ | -0.93 | $1.2×10^{-5}$ |
| 390 | RAPGEF2 | -1.30 | $1.1×10^{-15}$ | -1.08 | $1.4×10^{-4}$ |
| 391 | MED4 | -0.81 | $1.1×10^{-15}$ | -0.74 | $5.3×10^{-5}$ |
| 392 | RNF166 | 1.04 | $1.1×10^{-15}$ | 1.10 | $4.9×10^{-6}$ |
| 393 | ENSG00000245498.7 | 1.26 | $1.1×10^{-15}$ | 1.26 | $9.2×10^{-7}$ |
| 394 | MTLN | 0.98 | $1.1×10^{-15}$ | 0.96 | $1.2×10^{-4}$ |
| 395 | EID1 | 0.88 | $1.2×10^{-15}$ | 0.69 | $2.0×10^{-6}$ |
| 396 | ZNF692 | 1.31 | $1.2×10^{-15}$ | 1.19 | $2.0×10^{-7}$ |
| 397 | NUMB | -1.25 | $1.2×10^{-15}$ | -1.12 | $1.1×10^{-5}$ |

| Rank | Gene identifier | Versus all log2FC | Versus all q value | Versus healthy log2FC | Versus healthy q value |
| --- | --- | --- | --- | --- | --- |
| 398 | LINC02298 | 3.06 | $1.2×10^{-15}$ | 2.89 | $1.4×10^{-5}$ |
| 399 | GPR3 | 3.95 | $1.3×10^{-15}$ | 4.02 | $1.1×10^{-4}$ |
| 400 | NUP214 | -1.11 | $1.3×10^{-15}$ | -1.03 | $3.9×10^{-5}$ |
| 401 | UQCRFS1 | 0.62 | $1.3×10^{-15}$ | 0.59 | $4.3×10^{-5}$ |
| 402 | RECQL5 | -0.97 | $1.3×10^{-15}$ | -0.87 | $3.8×10^{-6}$ |
| 403 | MAPKAPK5-AS1 | 1.30 | $1.3×10^{-15}$ | 1.03 | $5.7×10^{-5}$ |
| 404 | PPP2R3A | -1.48 | $1.3×10^{-15}$ | -1.48 | $6.5×10^{-6}$ |
| 405 | MRPL33 | 0.87 | $1.3×10^{-15}$ | 1.11 | $1.8×10^{-7}$ |
| 406 | IBTK | -1.00 | $1.3×10^{-15}$ | -0.98 | $2.4×10^{-5}$ |
| 407 | UNC119B | 1.44 | $1.4×10^{-15}$ | 1.20 | $2.0×10^{-8}$ |
| 408 | FCRLB | 1.01 | $1.4×10^{-15}$ | 0.97 | $2.7×10^{-5}$ |
| 409 | S100A14 | 3.24 | $1.4×10^{-15}$ | 3.67 | 0.002 |
| 410 | THRAP3 | -0.76 | $1.4×10^{-15}$ | -0.75 | $4.9×10^{-6}$ |
| 411 | PHF14 | -1.31 | $1.4×10^{-15}$ | -1.33 | $1.1×10^{-6}$ |
| 412 | KCTD11 | 1.29 | $1.5×10^{-15}$ | 1.37 | $5.4×10^{-8}$ |
| 413 | RETSAT | 1.13 | $1.5×10^{-15}$ | 0.94 | $7.0×10^{-8}$ |
| 414 | ARID4A | -1.34 | $1.5×10^{-15}$ | -1.40 | $1.6×10^{-6}$ |
| 415 | THBS1 | -1.92 | $1.5×10^{-15}$ | -1.64 | $1.0×10^{-5}$ |
| 416 | ELP3 | -0.89 | $1.6×10^{-15}$ | -0.76 | $4.2×10^{-5}$ |
| 417 | AREL1 | -1.02 | $1.6×10^{-15}$ | -0.97 | $2.5×10^{-5}$ |
| 418 | H3C10 | 2.59 | $1.6×10^{-15}$ | 3.51 | $1.4×10^{-6}$ |
| 419 | BAZ2B | -1.47 | $1.6×10^{-15}$ | -1.39 | $5.0×10^{-5}$ |
| 420 | ENSG00000253330.1 | 3.58 | $1.6×10^{-15}$ | 5.85 | $3.9×10^{-7}$ |
| 421 | MRPS11 | 0.82 | $1.7×10^{-15}$ | 0.77 | $2.6×10^{-4}$ |
| 422 | SRGAP1 | -1.70 | $1.7×10^{-15}$ | -1.66 | $4.9×10^{-6}$ |
| 423 | TLK1 | -1.30 | $1.7×10^{-15}$ | -1.27 | $2.3×10^{-5}$ |
| 424 | TYMSOS | 2.27 | $1.7×10^{-15}$ | 1.58 | $4.2×10^{-7}$ |
| 425 | HNRNPLL | -0.72 | $1.7×10^{-15}$ | -0.83 | $8.6×10^{-6}$ |
| 426 | ISCU | 1.07 | $1.7×10^{-15}$ | 0.88 | $1.9×10^{-6}$ |
| 427 | CLP1 | 1.22 | $1.7×10^{-15}$ | 1.32 | $2.2×10^{-5}$ |
| 428 | ENSG00000246130.1 | 4.60 | $1.7×10^{-15}$ | 5.20 | $8.0×10^{-5}$ |
| 429 | NRP1 | -1.00 | $1.8×10^{-15}$ | -1.01 | $3.0×10^{-7}$ |
| 430 | FNDC3B | -1.39 | $1.8×10^{-15}$ | -1.36 | $2.6×10^{-5}$ |
| 431 | PTEN | -1.23 | $1.8×10^{-15}$ | -1.38 | $3.7×10^{-7}$ |
| 432 | TRPS1 | -1.64 | $1.8×10^{-15}$ | -1.64 | $1.4×10^{-6}$ |
| 433 | TRA2B | -0.91 | $1.9×10^{-15}$ | -0.90 | $2.9×10^{-6}$ |
| 434 | DPH3 | 1.09 | $1.9×10^{-15}$ | 1.17 | $1.1×10^{-6}$ |
| 435 | ZCCHC3 | 1.08 | $1.9×10^{-15}$ | 1.10 | $2.3×10^{-5}$ |
| 436 | PIBF1 | -1.52 | $1.9×10^{-15}$ | -1.55 | $8.0×10^{-6}$ |
| 437 | ZNF785 | 1.43 | $1.9×10^{-15}$ | 1.12 | $3.4×10^{-7}$ |
| 438 | LRSAM1 | -1.04 | $2.0×10^{-15}$ | -1.05 | $2.1×10^{-6}$ |
| 439 | CRBN | -1.07 | $2.0×10^{-15}$ | -1.04 | $1.3×10^{-5}$ |
| 440 | KRIT1 | -1.42 | $2.1×10^{-15}$ | -1.41 | $5.7×10^{-5}$ |
| 441 | AHR | -1.55 | $2.1×10^{-15}$ | -1.45 | $8.2×10^{-6}$ |
| 442 | ATOH7 | 3.85 | $2.1×10^{-15}$ | 4.38 | $6.8×10^{-7}$ |
| 443 | PPHLN1 | -0.70 | $2.2×10^{-15}$ | -0.65 | $5.1×10^{-5}$ |
| 444 | THNSL1 | 1.45 | $2.2×10^{-15}$ | 1.26 | $9.6×10^{-7}$ |
| 445 | KCTD6 | 0.93 | $2.2×10^{-15}$ | 0.79 | $2.7×10^{-5}$ |
| 446 | ENSG00000260000.2 | 2.05 | $2.3×10^{-15}$ | 2.04 | $3.9×10^{-6}$ |
| 447 | ENSG00000250934.3 | 4.38 | $2.4×10^{-15}$ | 5.09 | $1.6×10^{-7}$ |

| Rank | Gene identifier | Versus all log2FC | Versus all q value | Versus healthy log2FC | Versus healthy q value |
|---|---|---|---|---|---|
| 448 | PSME4 | -1.31 | $2.4×10^{-15}$ | -1.21 | $1.4×10^{-5}$ |
| 449 | DHRS11 | 1.92 | $2.4×10^{-15}$ | 1.59 | $2.0×10^{-6}$ |
| 450 | TP53RK | 0.98 | $2.6×10^{-15}$ | 1.06 | $3.3×10^{-7}$ |
| 451 | NR2C2 | -1.27 | $2.7×10^{-15}$ | -1.11 | $2.3×10^{-5}$ |
| 452 | HCG11 | 1.35 | $2.7×10^{-15}$ | 1.02 | $4.6×10^{-7}$ |
| 453 | PHACTR1 | -1.58 | $2.8×10^{-15}$ | -1.40 | $1.2×10^{-5}$ |
| 454 | SLC34A3 | 4.37 | $2.9×10^{-15}$ | 4.98 | $4.3×10^{-6}$ |
| 455 | SNHG9 | 2.33 | $3.1×10^{-15}$ | 2.21 | $3.4×10^{-5}$ |
| 456 | KLRK1 | 4.20 | $3.1×10^{-15}$ | 5.13 | $1.6×10^{-8}$ |
| 457 | XRCC4 | -1.28 | $3.1×10^{-15}$ | -1.35 | $2.9×10^{-6}$ |
| 458 | CAST | -0.73 | $3.1×10^{-15}$ | -0.75 | $4.2×10^{-6}$ |
| 459 | WAC | -1.25 | $3.3×10^{-15}$ | -1.00 | $5.6×10^{-6}$ |
| 460 | CTBP2 | -0.78 | $3.3×10^{-15}$ | -0.89 | $4.6×10^{-7}$ |
| 461 | WDR73 | 0.70 | $3.3×10^{-15}$ | 0.88 | $8.2×10^{-8}$ |
| 462 | TRAF4 | 1.23 | $3.3×10^{-15}$ | 1.24 | $1.6×10^{-6}$ |
| 463 | ENSG00000265118.5 | 5.02 | $3.5×10^{-15}$ | 6.54 | $1.2×10^{-7}$ |
| 464 | LY6G6C | 4.09 | $3.5×10^{-15}$ | 4.36 | $2.1×10^{-5}$ |
| 465 | FOXS1 | 5.20 | $3.7×10^{-15}$ | 5.84 | 0.001 |
| 466 | MAP7D1 | -0.75 | $3.8×10^{-15}$ | -0.77 | $4.1×10^{-7}$ |
| 467 | GASAL1 | 2.14 | $3.8×10^{-15}$ | 2.00 | $5.6×10^{-4}$ |
| 468 | ERC1 | -1.11 | $3.8×10^{-15}$ | -1.17 | $1.7×10^{-5}$ |
| 469 | TNRC18 | -0.99 | $3.9×10^{-15}$ | -0.96 | $9.2×10^{-7}$ |
| 470 | PHLDA2 | 2.37 | $3.9×10^{-15}$ | 2.66 | $6.8×10^{-6}$ |
| 471 | LRRC3C | 4.02 | $3.9×10^{-15}$ | 4.62 | $5.7×10^{-6}$ |
| 472 | ULBP3 | 1.43 | $4.2×10^{-15}$ | 1.47 | $8.5×10^{-7}$ |
| 473 | DIAPH2 | -1.78 | $4.3×10^{-15}$ | -1.83 | $1.2×10^{-5}$ |
| 474 | RSPRY1 | -0.72 | $4.4×10^{-15}$ | -0.73 | $1.6×10^{-6}$ |
| 475 | ENSG00000244560.7 | 1.52 | $4.4×10^{-15}$ | 1.56 | $3.6×10^{-8}$ |
| 476 | LRRFIP2 | -1.16 | $4.4×10^{-15}$ | -1.05 | $6.1×10^{-7}$ |
| 477 | DDX17 | -1.12 | $4.7×10^{-15}$ | -0.92 | $8.4×10^{-5}$ |
| 478 | UCN | 2.54 | $4.8×10^{-15}$ | 3.24 | $1.0×10^{-4}$ |
| 479 | PDE6C | 3.45 | $4.8×10^{-15}$ | 3.73 | $6.2×10^{-6}$ |
| 480 | CDK8 | -0.99 | $4.8×10^{-15}$ | -1.03 | $2.0×10^{-5}$ |
| 481 | PPP1R12A | -0.92 | $4.9×10^{-15}$ | -0.85 | $1.8×10^{-6}$ |
| 482 | PCYOX1L | 2.04 | $5.1×10^{-15}$ | 1.64 | $3.4×10^{-8}$ |
| 483 | DMAC1 | 0.94 | $5.1×10^{-15}$ | 0.81 | $1.3×10^{-5}$ |
| 484 | MGARP | 2.22 | $5.2×10^{-15}$ | 1.55 | $3.9×10^{-8}$ |
| 485 | CHD9 | -0.92 | $5.2×10^{-15}$ | -0.94 | $2.9×10^{-5}$ |
| 486 | TRIM4 | -0.68 | $5.4×10^{-15}$ | -0.67 | $3.4×10^{-5}$ |
| 487 | LINC01152 | 2.54 | $5.4×10^{-15}$ | 2.46 | $4.1×10^{-5}$ |
| 488 | UBR5-DT | 2.09 | $5.5×10^{-15}$ | 2.32 | $1.0×10^{-6}$ |
| 489 | ACOT9 | -0.75 | $5.6×10^{-15}$ | -0.79 | $2.9×10^{-6}$ |
| 490 | UFC1 | 0.70 | $6.1×10^{-15}$ | 0.56 | $1.2×10^{-5}$ |
| 491 | LCMT2 | 0.91 | $6.1×10^{-15}$ | 0.93 | $2.8×10^{-5}$ |
| 492 | ZZZ3 | -0.99 | $6.2×10^{-15}$ | -0.98 | $6.9×10^{-6}$ |
| 493 | PRKG1 | -1.84 | $6.4×10^{-15}$ | -1.82 | $2.6×10^{-5}$ |
| 494 | ENSG00000286883.1 | 2.90 | $6.4×10^{-15}$ | 3.36 | $7.0×10^{-5}$ |
| 495 | PINCR | 3.69 | $6.5×10^{-15}$ | 3.66 | $2.6×10^{-4}$ |
| 496 | USP24 | -0.80 | $6.6×10^{-15}$ | -0.94 | $8.8×10^{-6}$ |
| 497 | MIR1302-9HG | 3.65 | $6.8×10^{-15}$ | 5.42 | $7.5×10^{-7}$ |

| Rank | Gene identifier | Versus all log2FC | Versus all q value | Versus healthy log2FC | Versus healthy q value |
| --- | --- | --- | --- | --- | --- |
| 498 | ENSG00000288062.1 | 3.96 | $6.8×10^{-15}$ | 4.16 | $2.4×10^{-6}$ |
| 499 | PPP4R3A | -0.91 | $6.9×10^{-15}$ | -0.86 | $1.8×10^{-6}$ |
| 500 | DUS2 | -1.13 | $7.0×10^{-15}$ | -1.28 | $4.6×10^{-7}$ |
| 501 | XRN2 | -0.96 | $7.1×10^{-15}$ | -0.81 | $2.2×10^{-5}$ |
| 502 | PDS5A | -1.02 | $7.2×10^{-15}$ | -1.15 | $1.2×10^{-5}$ |
| 503 | AP1AR-DT | 2.03 | $7.3×10^{-15}$ | 1.99 | $8.7×10^{-6}$ |
| 504 | ENSG00000236393.2 | 2.27 | $7.4×10^{-15}$ | 1.99 | $5.1×10^{-6}$ |
| 505 | CENPBD1P1 | 0.84 | $7.5×10^{-15}$ | 0.63 | $1.1×10^{-5}$ |
| 506 | GGNBP2 | -0.68 | $7.9×10^{-15}$ | -0.64 | $1.5×10^{-5}$ |
| 507 | ENSG00000230628.1 | 4.26 | $8.0×10^{-15}$ | 5.49 | $3.6×10^{-8}$ |
| 508 | ZNF286B | 1.55 | $8.0×10^{-15}$ | 1.48 | $1.1×10^{-4}$ |
| 509 | DOLK | 1.05 | $8.0×10^{-15}$ | 0.90 | $1.6×10^{-5}$ |
| 510 | GEMIN6 | 0.88 | $8.1×10^{-15}$ | 0.85 | $4.8×10^{-5}$ |
| 511 | ENSG00000286174.1 | 4.07 | $8.1×10^{-15}$ | 5.85 | $8.2×10^{-8}$ |
| 512 | ENSG00000288752.1 | 2.74 | $8.2×10^{-15}$ | 2.81 | $1.2×10^{-5}$ |
| 513 | COX7A2 | 0.75 | $8.5×10^{-15}$ | 0.77 | $4.3×10^{-6}$ |
| 514 | PPP1R3F | 1.26 | $9.0×10^{-15}$ | 1.22 | $3.8×10^{-7}$ |
| 515 | USB1 | 0.96 | $9.0×10^{-15}$ | 1.12 | $1.3×10^{-6}$ |
| 516 | NGLY1 | -1.01 | $9.0×10^{-15}$ | -0.93 | $3.7×10^{-6}$ |
| 517 | ENSG00000167807.15 | 3.20 | $9.0×10^{-15}$ | 3.65 | $1.1×10^{-4}$ |
| 518 | INAFM2 | 1.67 | $9.1×10^{-15}$ | 1.60 | $1.3×10^{-6}$ |
| 519 | TMEM115 | 0.85 | $9.8×10^{-15}$ | 0.96 | $3.3×10^{-5}$ |
| 520 | ENSG00000287219.1 | 3.48 | $9.8×10^{-15}$ | 3.38 | $1.6×10^{-4}$ |
| 521 | CDKAL1 | -1.49 | $9.8×10^{-15}$ | -1.36 | $4.0×10^{-6}$ |
| 522 | ZNF430 | -1.38 | $9.8×10^{-15}$ | -1.35 | $2.5×10^{-6}$ |
| 523 | ENSG00000255508.7 | 1.72 | $9.8×10^{-15}$ | 1.68 | $8.4×10^{-7}$ |
| 524 | BORCS6 | 1.10 | $9.9×10^{-15}$ | 0.83 | $6.6×10^{-5}$ |
| 525 | PARN | -1.28 | $9.9×10^{-15}$ | -1.51 | $3.0×10^{-6}$ |
| 526 | PARD3B | -1.50 | $1.0×10^{-14}$ | -1.71 | $1.6×10^{-5}$ |
| 527 | TARDBP | -0.63 | $1.0×10^{-14}$ | -0.63 | $5.0×10^{-6}$ |
| 528 | LYNX1 | 2.16 | $1.0×10^{-14}$ | 1.68 | $1.8×10^{-7}$ |
| 529 | CCN3 | 0.99 | $1.1×10^{-14}$ | 0.96 | $7.0×10^{-6}$ |
| 530 | RPS19BP1 | 0.83 | $1.1×10^{-14}$ | 0.73 | $1.0×10^{-4}$ |
| 531 | ACTBL2 | 4.37 | $1.1×10^{-14}$ | 4.42 | $2.0×10^{-5}$ |
| 532 | ENSG00000263826.1 | 3.78 | $1.1×10^{-14}$ | 4.14 | $1.9×10^{-5}$ |
| 533 | TP53INP2 | 1.55 | $1.1×10^{-14}$ | 1.56 | $2.0×10^{-8}$ |
| 534 | ENSG00000273335.1 | 3.38 | $1.1×10^{-14}$ | 3.55 | $3.5×10^{-5}$ |
| 535 | SPESP1 | 1.07 | $1.2×10^{-14}$ | 0.88 | $8.7×10^{-6}$ |
| 536 | TSPYL4 | 1.08 | $1.2×10^{-14}$ | 0.98 | $1.2×10^{-6}$ |
| 537 | INPP5D | 2.75 | $1.2×10^{-14}$ | 2.80 | $5.3×10^{-5}$ |
| 538 | HTR2A | 2.54 | $1.2×10^{-14}$ | 1.95 | $1.6×10^{-5}$ |
| 539 | SP6 | 3.08 | $1.2×10^{-14}$ | 3.73 | $4.8×10^{-5}$ |
| 540 | HNRNPD | -1.29 | $1.2×10^{-14}$ | -1.14 | $1.1×10^{-6}$ |
| 541 | B3GAT3 | 0.89 | $1.2×10^{-14}$ | 0.86 | $2.5×10^{-5}$ |
| 542 | SNHG12 | 1.65 | $1.2×10^{-14}$ | 2.10 | $7.4×10^{-7}$ |
| 543 | ZNF23 | 1.13 | $1.2×10^{-14}$ | 1.08 | $3.6×10^{-6}$ |
| 544 | SETD2 | -0.86 | $1.3×10^{-14}$ | -0.85 | $2.8×10^{-5}$ |
| 545 | ENSG00000275479.1 | 3.96 | $1.3×10^{-14}$ | 4.20 | $2.5×10^{-5}$ |
| 546 | HELZ-AS1 | 3.41 | $1.3×10^{-14}$ | 3.67 | $1.5×10^{-5}$ |
| 547 | SMCP | 3.52 | $1.4×10^{-14}$ | 3.28 | $1.9×10^{-5}$ |

| Rank | Gene identifier | Versus all log2FC | Versus all q value | Versus healthy log2FC | Versus healthy q value |
| --- | --- | --- | --- | --- | --- |
| 548 | WDR59 | -0.79 | $1.5×10^{-14}$ | -0.85 | $3.0×10^{-6}$ |
| 549 | CNOT2 | -1.37 | $1.5×10^{-14}$ | -1.13 | $8.5×10^{-6}$ |
| 550 | HSBP1 | 0.96 | $1.5×10^{-14}$ | 0.85 | $7.2×10^{-7}$ |
| 551 | WNT3 | 1.75 | $1.5×10^{-14}$ | 1.99 | $1.7×10^{-6}$ |
| 552 | PHYHIP | 2.59 | $1.6×10^{-14}$ | 2.38 | $2.5×10^{-6}$ |
| 553 | DOCK10 | -1.61 | $1.7×10^{-14}$ | -1.45 | $1.1×10^{-6}$ |
| 554 | TMF1 | -0.89 | $1.7×10^{-14}$ | -0.78 | $1.1×10^{-4}$ |
| 555 | CLDN1 | 5.18 | $1.7×10^{-14}$ | 6.40 | $6.1×10^{-6}$ |
| 556 | AGPS | -0.89 | $1.7×10^{-14}$ | -0.96 | $1.2×10^{-5}$ |
| 557 | MRPL10 | 0.63 | $1.7×10^{-14}$ | 0.72 | $1.1×10^{-5}$ |
| 558 | POLR1H | 0.97 | $1.8×10^{-14}$ | 0.88 | $9.9×10^{-5}$ |
| 559 | PARS2 | 1.12 | $1.8×10^{-14}$ | 1.12 | $3.0×10^{-5}$ |
| 560 | SMIM10L1 | 0.66 | $1.8×10^{-14}$ | 0.69 | $1.1×10^{-6}$ |
| 561 | ZFHX3 | -0.99 | $1.9×10^{-14}$ | -0.85 | $7.9×10^{-6}$ |
| 562 | RBM48 | 1.16 | $2.1×10^{-14}$ | 1.44 | $2.0×10^{-8}$ |
| 563 | H3C6 | 2.08 | $2.1×10^{-14}$ | 2.78 | $2.0×10^{-8}$ |
| 564 | ROCK1 | -0.79 | $2.1×10^{-14}$ | -0.90 | $1.1×10^{-5}$ |
| 565 | PDE4C | 3.85 | $2.2×10^{-14}$ | 5.40 | $1.0×10^{-5}$ |
| 566 | TUBA4A | 2.02 | $2.3×10^{-14}$ | 1.48 | $3.8×10^{-5}$ |
| 567 | MIDN | -1.39 | $2.3×10^{-14}$ | -1.26 | $3.8×10^{-7}$ |
| 568 | AQP11 | 1.84 | $2.4×10^{-14}$ | 1.49 | $4.9×10^{-7}$ |
| 569 | TNRC6B | -1.03 | $2.4×10^{-14}$ | -1.02 | $5.3×10^{-5}$ |
| 570 | C19ORF53 | 0.73 | $2.4×10^{-14}$ | 0.67 | $3.9×10^{-5}$ |
| 571 | THEM4 | 1.03 | $2.4×10^{-14}$ | 0.91 | $3.8×10^{-6}$ |
| 572 | MON2 | -0.76 | $2.5×10^{-14}$ | -0.77 | $1.4×10^{-4}$ |
| 573 | CHAMP1 | 0.94 | $2.5×10^{-14}$ | 0.90 | $1.7×10^{-6}$ |
| 574 | SLIT2 | -1.65 | $2.6×10^{-14}$ | -1.66 | $1.3×10^{-7}$ |
| 575 | XPO1 | -1.08 | $2.6×10^{-14}$ | -0.85 | $2.1×10^{-5}$ |
| 576 | RANGRF | 0.80 | $2.6×10^{-14}$ | 0.71 | $1.8×10^{-4}$ |
| 577 | LZTS3 | 1.13 | $2.8×10^{-14}$ | 1.21 | $1.4×10^{-7}$ |
| 578 | ZFPL1 | 0.97 | $2.8×10^{-14}$ | 0.78 | $1.2×10^{-4}$ |
| 579 | CPSF2 | -0.92 | $3.1×10^{-14}$ | -0.89 | $1.1×10^{-5}$ |
| 580 | BEX4 | 1.56 | $3.1×10^{-14}$ | 1.47 | $1.0×10^{-6}$ |
| 581 | SETDB1 | -1.10 | $3.2×10^{-14}$ | -0.94 | $1.6×10^{-5}$ |
| 582 | HOXA11-AS | 1.06 | $3.2×10^{-14}$ | 0.89 | 0.001 |
| 583 | NDUFA8 | 0.74 | $3.4×10^{-14}$ | 0.57 | $2.7×10^{-4}$ |
| 584 | ENSG00000279161.1 | 2.85 | $3.4×10^{-14}$ | 3.30 | $1.8×10^{-5}$ |
| 585 | FBXL6 | 0.80 | $3.4×10^{-14}$ | 0.81 | $5.4×10^{-5}$ |
| 586 | ENSG00000250770.4 | 4.02 | $3.4×10^{-14}$ | 3.05 | $3.0×10^{-7}$ |
| 587 | ESCO1 | -1.19 | $3.5×10^{-14}$ | -1.13 | $1.2×10^{-5}$ |
| 588 | P2RY2 | 3.61 | $3.5×10^{-14}$ | 5.27 | $6.0×10^{-6}$ |
| 589 | AP1G2-AS1 | 1.72 | $3.6×10^{-14}$ | 1.96 | $1.7×10^{-6}$ |
| 590 | LTB4R | 1.20 | $3.6×10^{-14}$ | 1.19 | $1.5×10^{-4}$ |
| 591 | LPAR1 | -1.13 | $3.6×10^{-14}$ | -1.17 | $7.3×10^{-7}$ |
| 592 | KLHL11 | 1.27 | $3.6×10^{-14}$ | 1.21 | $1.1×10^{-5}$ |
| 593 | ZBTB48 | 0.97 | $3.6×10^{-14}$ | 0.97 | $2.3×10^{-5}$ |
| 594 | TRAC | 4.30 | $3.7×10^{-14}$ | 3.91 | $1.8×10^{-4}$ |
| 595 | CEP170 | -0.86 | $3.7×10^{-14}$ | -0.85 | $1.1×10^{-5}$ |
| 596 | RPTN | 4.21 | $3.7×10^{-14}$ | 2.19 | $2.0×10^{-5}$ |
| 597 | C2CD2L | 1.26 | $3.7×10^{-14}$ | 1.29 | $1.1×10^{-6}$ |

| Rank | Gene identifier | Versus all log2FC | Versus all q value | Versus healthy log2FC | Versus healthy q value |
| --- | --- | --- | --- | --- | --- |
| 598 | ARMH3 | -0.98 | $3.8×10^{-14}$ | -1.02 | $1.3×10^{-5}$ |
| 599 | HNRNPA3 | -1.20 | $3.8×10^{-14}$ | -1.07 | $7.2×10^{-7}$ |
| 600 | ENSG00000289123.1 | 2.16 | $3.9×10^{-14}$ | 1.61 | $4.2×10^{-4}$ |
| 601 | DOHH | 1.33 | $3.9×10^{-14}$ | 1.50 | $5.1×10^{-5}$ |
| 602 | ENSG00000264666.2 | 2.62 | $4.0×10^{-14}$ | 2.17 | $5.1×10^{-5}$ |
| 603 | TRAPPC8 | -0.96 | $4.0×10^{-14}$ | -1.10 | $2.3×10^{-5}$ |
| 604 | MAPK13 | 1.07 | $4.1×10^{-14}$ | 0.98 | $3.9×10^{-6}$ |
| 605 | PCAT6 | 1.99 | $4.1×10^{-14}$ | 1.62 | $5.2×10^{-5}$ |
| 606 | IRS1 | -1.01 | $4.1×10^{-14}$ | -1.07 | $9.2×10^{-7}$ |
| 607 | RNF227 | 1.29 | $4.3×10^{-14}$ | 1.12 | $1.7×10^{-5}$ |
| 608 | SPPL3 | -0.58 | $4.4×10^{-14}$ | -0.65 | $1.1×10^{-6}$ |
| 609 | USP32 | -0.86 | $4.5×10^{-14}$ | -0.94 | $9.0×10^{-6}$ |
| 610 | TRPC4AP | -0.64 | $4.6×10^{-14}$ | -0.58 | $9.7×10^{-6}$ |
| 611 | FAM120B | -0.68 | $4.6×10^{-14}$ | -0.65 | $7.9×10^{-5}$ |
| 612 | CTU2 | 1.17 | $4.6×10^{-14}$ | 0.80 | 0.002 |
| 613 | ATG7 | -1.04 | $4.6×10^{-14}$ | -1.14 | $1.5×10^{-6}$ |
| 614 | LINC00475 | 2.26 | $4.6×10^{-14}$ | 2.25 | $1.2×10^{-6}$ |
| 615 | CDK12 | -1.40 | $4.7×10^{-14}$ | -1.13 | $6.3×10^{-5}$ |
| 616 | CHRNA3 | 3.85 | $4.8×10^{-14}$ | 4.16 | $6.9×10^{-7}$ |
| 617 | RPL32P29 | 1.34 | $4.9×10^{-14}$ | 1.46 | $7.2×10^{-7}$ |
| 618 | LINC00888 | 1.75 | $5.0×10^{-14}$ | 1.49 | $1.5×10^{-6}$ |
| 619 | RAB1A | -0.92 | $5.1×10^{-14}$ | -0.93 | $1.4×10^{-5}$ |
| 620 | SCN4B | 3.98 | $5.1×10^{-14}$ | 3.26 | $3.2×10^{-4}$ |
| 621 | PSMD4 | 0.57 | $5.5×10^{-14}$ | 0.59 | $1.3×10^{-4}$ |
| 622 | RNF24 | -1.09 | $5.6×10^{-14}$ | -1.21 | $1.4×10^{-6}$ |
| 623 | EXT1 | -1.76 | $5.8×10^{-14}$ | -1.45 | $7.8×10^{-7}$ |
| 624 | SLC25A24 | -0.80 | $5.8×10^{-14}$ | -0.97 | $2.1×10^{-6}$ |
| 625 | AKAP13 | -0.95 | $5.9×10^{-14}$ | -0.87 | $2.9×10^{-5}$ |
| 626 | PA2G4 | 1.05 | $6.0×10^{-14}$ | 0.94 | $4.1×10^{-6}$ |
| 627 | CAPZA1 | -0.70 | $6.0×10^{-14}$ | -0.70 | $4.1×10^{-6}$ |
| 628 | ATXN2 | -0.98 | $6.0×10^{-14}$ | -0.96 | $1.6×10^{-5}$ |
| 629 | TBCC | 0.91 | $6.1×10^{-14}$ | 0.95 | $5.7×10^{-6}$ |
| 630 | UBE2G2 | 0.74 | $6.1×10^{-14}$ | 0.90 | $7.2×10^{-8}$ |
| 631 | ENSG00000278238.1 | 2.31 | $6.2×10^{-14}$ | 2.76 | $3.4×10^{-6}$ |
| 632 | ACBD3 | -0.60 | $6.2×10^{-14}$ | -0.66 | $5.4×10^{-6}$ |
| 633 | PUS3 | 0.76 | $6.2×10^{-14}$ | 0.91 | $1.1×10^{-6}$ |
| 634 | GOLPH3-DT | 1.58 | $6.4×10^{-14}$ | 1.78 | $5.0×10^{-5}$ |
| 635 | ENSG00000289517.1 | 4.53 | $6.5×10^{-14}$ | 6.49 | $4.0×10^{-6}$ |
| 636 | SLC2A8 | 1.09 | $6.8×10^{-14}$ | 0.97 | $5.5×10^{-5}$ |
| 637 | MBD2 | -1.02 | $6.9×10^{-14}$ | -0.89 | $2.4×10^{-6}$ |
| 638 | PRAG1 | 2.36 | $6.9×10^{-14}$ | 1.95 | $3.1×10^{-6}$ |
| 639 | INO80 | -1.31 | $7.0×10^{-14}$ | -1.29 | $2.5×10^{-6}$ |
| 640 | CELP | 3.66 | $7.0×10^{-14}$ | 4.84 | $4.2×10^{-6}$ |
| 641 | GTF2H4 | 0.95 | $7.1×10^{-14}$ | 0.80 | $2.7×10^{-5}$ |
| 642 | PAFAH1B2 | -0.71 | $7.1×10^{-14}$ | -0.68 | $2.5×10^{-5}$ |
| 643 | ZNF91 | -1.40 | $7.2×10^{-14}$ | -1.16 | $3.0×10^{-5}$ |
| 644 | ZNF579 | 0.85 | $7.4×10^{-14}$ | 0.98 | $8.5×10^{-6}$ |
| 645 | PRR12 | -1.25 | $7.6×10^{-14}$ | -1.25 | $1.1×10^{-5}$ |
| 646 | EXOC6B | -1.22 | $7.7×10^{-14}$ | -1.35 | $1.4×10^{-5}$ |
| 647 | ENSG00000287281.1 | 2.86 | $7.9×10^{-14}$ | 2.43 | $5.0×10^{-5}$ |

| Rank | Gene identifier | Versus all log2FC | Versus all q value | Versus healthy log2FC | Versus healthy q value |
| --- | --- | --- | --- | --- | --- |
| 648 | TSR2 | 0.68 | $7.9×10^{-14}$ | 0.74 | $1.6×10^{-5}$ |
| 649 | GDI2 | -0.59 | $8.0×10^{-14}$ | -0.69 | $1.6×10^{-6}$ |
| 650 | ENSG00000272382.1 | 3.68 | $8.0×10^{-14}$ | 5.01 | $1.4×10^{-6}$ |
| 651 | INHA | 3.19 | $8.1×10^{-14}$ | 3.27 | $1.5×10^{-5}$ |
| 652 | TENT5C | 2.77 | $8.2×10^{-14}$ | 2.54 | $7.3×10^{-7}$ |
| 653 | SMARCAD1 | -1.23 | $8.2×10^{-14}$ | -1.36 | $8.7×10^{-6}$ |
| 654 | METTL17 | 1.33 | $8.2×10^{-14}$ | 1.17 | $4.2×10^{-7}$ |
| 655 | ENSG00000287165.1 | 4.17 | $8.2×10^{-14}$ | 4.90 | $2.4×10^{-7}$ |
| 656 | BLOC1S4 | 0.81 | $8.4×10^{-14}$ | 0.82 | $6.8×10^{-5}$ |
| 657 | GBF1 | -0.78 | $8.4×10^{-14}$ | -0.84 | $1.6×10^{-5}$ |
| 658 | RASA1 | -0.95 | $8.4×10^{-14}$ | -1.11 | $2.7×10^{-6}$ |
| 659 | BRWD1 | -1.23 | $8.5×10^{-14}$ | -1.15 | $3.7×10^{-5}$ |
| 660 | ENSG00000261799.1 | -1.39 | $8.5×10^{-14}$ | -1.17 | $3.6×10^{-4}$ |
| 661 | GDAP2 | -0.95 | $8.5×10^{-14}$ | -1.00 | $5.8×10^{-5}$ |
| 662 | MCM3AP | -0.85 | $8.5×10^{-14}$ | -0.93 | $9.6×10^{-7}$ |
| 663 | ULK3 | 1.46 | $8.7×10^{-14}$ | 1.21 | $1.3×10^{-6}$ |
| 664 | ZNF22-AS1 | 1.41 | $8.7×10^{-14}$ | 1.46 | $2.8×10^{-5}$ |
| 665 | UTP18 | -1.29 | $9.0×10^{-14}$ | -1.11 | $2.6×10^{-6}$ |
| 666 | NDUFA6 | 0.95 | $9.0×10^{-14}$ | 0.78 | $2.4×10^{-5}$ |
| 667 | NCKAP1 | -0.74 | $9.2×10^{-14}$ | -0.89 | $3.3×10^{-6}$ |
| 668 | RABGAP1 | -1.03 | $9.4×10^{-14}$ | -0.89 | $6.2×10^{-5}$ |
| 669 | IFT27 | 1.17 | $9.4×10^{-14}$ | 0.87 | $3.8×10^{-6}$ |
| 670 | LINC01484 | 3.87 | $9.5×10^{-14}$ | 5.23 | $1.2×10^{-5}$ |
| 671 | RRAGA | 0.80 | $9.6×10^{-14}$ | 0.56 | $5.7×10^{-5}$ |
| 672 | TMEM52 | 2.03 | $9.6×10^{-14}$ | 1.30 | $7.5×10^{-5}$ |
| 673 | RPLP1P6 | 2.17 | $9.6×10^{-14}$ | 1.55 | $8.6×10^{-4}$ |
| 674 | MSL2 | -0.81 | $9.8×10^{-14}$ | -0.71 | $2.6×10^{-5}$ |
| 675 | PHPT1 | 0.89 | $9.8×10^{-14}$ | 0.80 | $2.6×10^{-6}$ |
| 676 | MAP3K7 | -0.90 | $1.0×10^{-13}$ | -0.89 | $3.4×10^{-5}$ |
| 677 | ENSG00000289334.1 | 3.76 | $1.0×10^{-13}$ | 3.66 | $3.4×10^{-5}$ |
| 678 | PMM2 | -1.25 | $1.0×10^{-13}$ | -1.13 | $1.3×10^{-6}$ |
| 679 | ZFYVE27 | 1.17 | $1.0×10^{-13}$ | 1.65 | $1.6×10^{-8}$ |
| 680 | TRIM7-AS1 | 3.93 | $1.0×10^{-13}$ | 4.06 | $3.3×10^{-5}$ |
| 681 | NDUFAF4 | 1.27 | $1.0×10^{-13}$ | 1.49 | $1.2×10^{-6}$ |
| 682 | LARS2 | -1.00 | $1.0×10^{-13}$ | -0.89 | $8.1×10^{-6}$ |
| 683 | WDCP | 0.89 | $1.0×10^{-13}$ | 0.82 | $9.2×10^{-7}$ |
| 684 | YIF1A | 1.15 | $1.1×10^{-13}$ | 0.81 | $3.3×10^{-4}$ |
| 685 | ZMYM4 | -1.14 | $1.1×10^{-13}$ | -1.04 | $1.7×10^{-5}$ |
| 686 | ARID1B | -0.99 | $1.1×10^{-13}$ | -0.94 | $1.8×10^{-5}$ |
| 687 | CEP68 | 1.34 | $1.2×10^{-13}$ | 1.31 | $1.6×10^{-7}$ |
| 688 | MRPS2 | 0.78 | $1.2×10^{-13}$ | 0.74 | $1.3×10^{-4}$ |
| 689 | ENSG00000232456.1 | 2.76 | $1.2×10^{-13}$ | 2.20 | $3.9×10^{-5}$ |
| 690 | SPAST | -1.28 | $1.2×10^{-13}$ | -1.53 | $9.6×10^{-6}$ |
| 691 | BRPF1 | 0.77 | $1.2×10^{-13}$ | 0.85 | $4.8×10^{-6}$ |
| 692 | USP8 | -0.86 | $1.2×10^{-13}$ | -0.77 | $3.9×10^{-5}$ |
| 693 | RAD54L2 | -0.77 | $1.2×10^{-13}$ | -0.70 | $3.9×10^{-5}$ |
| 694 | RHBDD1 | -0.81 | $1.3×10^{-13}$ | -0.75 | $1.4×10^{-5}$ |
| 695 | SNHG1 | 2.11 | $1.3×10^{-13}$ | 2.37 | $6.1×10^{-7}$ |
| 696 | LDLR | -1.46 | $1.3×10^{-13}$ | -1.59 | $2.2×10^{-5}$ |
| 697 | RARS1 | -0.68 | $1.3×10^{-13}$ | -0.76 | $2.2×10^{-6}$ |

| Rank | Gene identifier | Versus all log2FC | Versus all q value | Versus healthy log2FC | Versus healthy q value |
|---|---|---|---|---|---|
| 698 | ENSG00000284879.1 | -1.91 | $1.3×10^{-13}$ | -1.75 | $8.0×10^{-6}$ |
| 699 | ZNF609 | -1.20 | $1.3×10^{-13}$ | -1.08 | $3.0×10^{-5}$ |
| 700 | KDM5B | -1.23 | $1.4×10^{-13}$ | -1.08 | $2.6×10^{-5}$ |
| 701 | ECPAS | -0.99 | $1.4×10^{-13}$ | -0.89 | $3.7×10^{-5}$ |
| 702 | ENSG00000284773.1 | 2.61 | $1.4×10^{-13}$ | 2.35 | $2.4×10^{-6}$ |
| 703 | DIAPH1 | -0.85 | $1.4×10^{-13}$ | -0.83 | $1.4×10^{-6}$ |
| 704 | ENSG00000278472.1 | 3.62 | $1.4×10^{-13}$ | 3.73 | $4.2×10^{-5}$ |
| 705 | HOXC11 | 1.17 | $1.5×10^{-13}$ | 1.37 | $1.4×10^{-4}$ |
| 706 | SAT2 | 1.28 | $1.5×10^{-13}$ | 0.91 | $8.9×10^{-6}$ |
| 707 | LINC02051 | 4.10 | $1.6×10^{-13}$ | 4.55 | $4.5×10^{-6}$ |
| 708 | ENSG00000287737.2 | 1.83 | $1.6×10^{-13}$ | 2.32 | $2.9×10^{-6}$ |
| 709 | IL1B | 4.49 | $1.6×10^{-13}$ | 5.80 | $1.8×10^{-5}$ |
| 710 | TMEM81 | 1.85 | $1.6×10^{-13}$ | 1.44 | $2.4×10^{-5}$ |
| 711 | ANKRD27 | -1.01 | $1.7×10^{-13}$ | -1.14 | $2.1×10^{-6}$ |
| 712 | UBE2G1 | -0.72 | $1.7×10^{-13}$ | -0.70 | $6.1×10^{-6}$ |
| 713 | CISH | 1.94 | $1.7×10^{-13}$ | 1.57 | $2.2×10^{-6}$ |
| 714 | PABIR1 | 0.86 | $1.7×10^{-13}$ | 0.70 | $2.2×10^{-6}$ |
| 715 | DNM1L | -0.80 | $1.7×10^{-13}$ | -0.81 | $2.2×10^{-5}$ |
| 716 | POP5 | 1.12 | $1.7×10^{-13}$ | 0.78 | $1.0×10^{-5}$ |
| 717 | WRN | -1.19 | $1.7×10^{-13}$ | -1.06 | $1.7×10^{-4}$ |
| 718 | ENSG00000260619.1 | 4.05 | $1.7×10^{-13}$ | 5.28 | $1.2×10^{-7}$ |
| 719 | UBR1 | -1.03 | $1.7×10^{-13}$ | -0.85 | $9.9×10^{-5}$ |
| 720 | CUL1 | -1.13 | $1.7×10^{-13}$ | -0.91 | $8.8×10^{-6}$ |
| 721 | BBS10 | 0.72 | $1.7×10^{-13}$ | 0.58 | $2.5×10^{-5}$ |
| 722 | POU3F2 | 3.91 | $1.8×10^{-13}$ | 5.56 | $6.5×10^{-7}$ |
| 723 | ZC3H13 | -0.76 | $1.8×10^{-13}$ | -0.87 | $8.5×10^{-6}$ |
| 724 | CDK14 | -1.24 | $1.8×10^{-13}$ | -1.40 | $4.5×10^{-6}$ |
| 725 | TMEM18 | 0.68 | $1.8×10^{-13}$ | 0.71 | $1.5×10^{-6}$ |
| 726 | GPC2 | 1.68 | $1.9×10^{-13}$ | 2.39 | $4.9×10^{-6}$ |
| 727 | TMEM134 | 1.07 | $1.9×10^{-13}$ | 0.84 | $2.7×10^{-5}$ |
| 728 | INSIG1-DT | 2.25 | $1.9×10^{-13}$ | 1.65 | $3.6×10^{-7}$ |
| 729 | C2ORF73 | 3.15 | $1.9×10^{-13}$ | 2.43 | $4.1×10^{-5}$ |
| 730 | ZNF292 | -1.09 | $1.9×10^{-13}$ | -0.95 | $7.8×10^{-5}$ |
| 731 | TIAM2 | -1.35 | $2.0×10^{-13}$ | -1.58 | $2.0×10^{-6}$ |
| 732 | C16ORF95-DT | 2.41 | $2.0×10^{-13}$ | 2.21 | $2.6×10^{-5}$ |
| 733 | NUDT15 | 0.83 | $2.0×10^{-13}$ | 0.67 | $1.7×10^{-5}$ |
| 734 | TP53BP1 | -0.92 | $2.1×10^{-13}$ | -0.97 | $3.2×10^{-5}$ |
| 735 | LARP4B | -1.07 | $2.1×10^{-13}$ | -0.81 | $1.6×10^{-5}$ |
| 736 | GTF2A2 | 0.69 | $2.1×10^{-13}$ | 0.73 | $1.8×10^{-6}$ |
| 737 | NIPBL | -1.27 | $2.1×10^{-13}$ | -1.07 | $4.9×10^{-5}$ |
| 738 | PARG | -1.17 | $2.2×10^{-13}$ | -1.03 | $2.6×10^{-5}$ |
| 739 | ENSG00000277283.1 | 1.33 | $2.2×10^{-13}$ | 1.30 | $2.0×10^{-5}$ |
| 740 | GDI1 | 0.75 | $2.3×10^{-13}$ | 0.81 | $4.7×10^{-6}$ |
| 741 | POLE4 | 0.73 | $2.3×10^{-13}$ | 0.68 | $6.7×10^{-5}$ |
| 742 | RTL3 | 3.70 | $2.3×10^{-13}$ | 2.33 | $1.5×10^{-4}$ |
| 743 | ENSG00000232098.3 | 0.77 | $2.3×10^{-13}$ | 0.81 | $2.4×10^{-5}$ |
| 744 | ENSG00000285936.1 | 3.75 | $2.4×10^{-13}$ | 3.28 | $9.6×10^{-5}$ |
| 745 | NUP155 | -1.05 | $2.4×10^{-13}$ | -1.23 | $2.9×10^{-6}$ |
| 746 | POLR2F | 0.93 | $2.4×10^{-13}$ | 0.80 | $1.1×10^{-5}$ |
| 747 | MRPL9 | 0.55 | $2.4×10^{-13}$ | 0.49 | $1.8×10^{-4}$ |

| Rank | Gene identifier | Versus all log2FC | Versus all q value | Versus healthy log2FC | Versus healthy q value |
| --- | --- | --- | --- | --- | --- |
| 748 | FOXP2 | -1.68 | $2.4×10^{-13}$ | -1.84 | $3.5×10^{-5}$ |
| 749 | RBM26 | -0.93 | $2.5×10^{-13}$ | -0.71 | $1.6×10^{-5}$ |
| 750 | CCT4 | -0.75 | $2.5×10^{-13}$ | -0.95 | $2.7×10^{-7}$ |
| 751 | TPR | -0.89 | $2.5×10^{-13}$ | -0.90 | $3.6×10^{-5}$ |
| 752 | PNMA1 | 1.01 | $2.6×10^{-13}$ | 0.85 | $1.5×10^{-6}$ |
| 753 | ENSG00000278703.1 | 3.40 | $2.6×10^{-13}$ | 3.32 | $4.9×10^{-5}$ |
| 754 | ZNF148 | -0.75 | $2.6×10^{-13}$ | -0.77 | $6.8×10^{-5}$ |
| 755 | LIPT2 | 2.61 | $2.6×10^{-13}$ | 2.47 | $3.1×10^{-5}$ |
| 756 | ZCCHC7 | -0.93 | $2.6×10^{-13}$ | -0.82 | $4.1×10^{-5}$ |
| 757 | ENSG00000272913.1 | 1.32 | $2.7×10^{-13}$ | 0.94 | $1.5×10^{-5}$ |
| 758 | MYL5 | 1.03 | $2.7×10^{-13}$ | 0.88 | $3.6×10^{-5}$ |
| 759 | DGCR6 | 1.79 | $2.8×10^{-13}$ | 1.16 | $2.3×10^{-5}$ |
| 760 | HDAC4 | -1.13 | $2.8×10^{-13}$ | -1.14 | $4.4×10^{-5}$ |
| 761 | DHH | 4.11 | $2.9×10^{-13}$ | 5.01 | $4.7×10^{-7}$ |
| 762 | ARID3C | 2.84 | $2.9×10^{-13}$ | 2.47 | 0.003 |
| 763 | BTBD9 | -0.95 | $2.9×10^{-13}$ | -1.05 | $2.0×10^{-5}$ |
| 764 | HOXA-AS2 | 1.80 | $3.0×10^{-13}$ | 1.78 | 0.002 |
| 765 | CASC15 | 2.30 | $3.0×10^{-13}$ | 3.10 | $6.7×10^{-7}$ |
| 766 | ENSG00000262003.1 | 2.28 | $3.1×10^{-13}$ | 2.52 | $1.1×10^{-6}$ |
| 767 | UIMC1 | -1.04 | $3.1×10^{-13}$ | -0.91 | $3.1×10^{-6}$ |
| 768 | RINL | 1.85 | $3.2×10^{-13}$ | 1.39 | $4.3×10^{-6}$ |
| 769 | ZNF749 | 1.16 | $3.2×10^{-13}$ | 1.19 | $7.8×10^{-6}$ |
| 770 | NCOR1 | -1.12 | $3.2×10^{-13}$ | -1.17 | $3.3×10^{-6}$ |
| 771 | SVIP | 1.26 | $3.2×10^{-13}$ | 1.23 | $1.1×10^{-7}$ |
| 772 | ENSG00000277287.1 | 1.80 | $3.2×10^{-13}$ | 1.16 | $3.7×10^{-6}$ |
| 773 | ENSG00000285884.2 | 3.29 | $3.3×10^{-13}$ | 2.33 | $3.7×10^{-5}$ |
| 774 | C19ORF25 | 0.69 | $3.3×10^{-13}$ | 0.74 | $8.4×10^{-6}$ |
| 775 | MED8 | -1.15 | $3.3×10^{-13}$ | -0.89 | $4.3×10^{-7}$ |
| 776 | MLF2 | 0.62 | $3.3×10^{-13}$ | 0.58 | $1.1×10^{-5}$ |
| 777 | ENSG00000260274.1 | 1.70 | $3.4×10^{-13}$ | 1.36 | $3.2×10^{-4}$ |
| 778 | CCDC51 | 1.17 | $3.5×10^{-13}$ | 0.85 | $3.9×10^{-5}$ |
| 779 | TGFB3 | 1.46 | $3.5×10^{-13}$ | 1.52 | $2.2×10^{-6}$ |
| 780 | PALMD | 2.82 | $3.5×10^{-13}$ | 1.92 | $1.2×10^{-5}$ |
| 781 | MYNN | -0.69 | $3.5×10^{-13}$ | -0.71 | $1.3×10^{-5}$ |
| 782 | ENSG00000255224.1 | 1.64 | $3.5×10^{-13}$ | 1.48 | $1.5×10^{-5}$ |
| 783 | TCEAL1 | 1.04 | $3.6×10^{-13}$ | 1.10 | $3.5×10^{-7}$ |
| 784 | CNOT6L | -1.24 | $3.7×10^{-13}$ | -1.20 | $9.2×10^{-6}$ |
| 785 | COMMD3 | 0.73 | $3.7×10^{-13}$ | 0.55 | $1.7×10^{-5}$ |
| 786 | ENSG00000259553.6 | 3.95 | $3.7×10^{-13}$ | 4.44 | $1.6×10^{-5}$ |
| 787 | GRSF1 | -0.56 | $3.7×10^{-13}$ | -0.61 | $1.3×10^{-5}$ |
| 788 | SENP1 | -1.17 | $3.8×10^{-13}$ | -0.95 | $2.2×10^{-5}$ |
| 789 | ILF2 | 0.70 | $4.0×10^{-13}$ | 0.57 | $5.4×10^{-4}$ |
| 790 | NOG | 2.72 | $4.0×10^{-13}$ | 3.60 | $2.8×10^{-5}$ |
| 791 | NUP98 | -1.08 | $4.1×10^{-13}$ | -0.94 | $2.0×10^{-5}$ |
| 792 | MRM2 | 0.78 | $4.1×10^{-13}$ | 0.71 | $1.2×10^{-5}$ |
| 793 | SMIM10L2A | 3.21 | $4.1×10^{-13}$ | 2.83 | $2.6×10^{-4}$ |
| 794 | ARHGAP23 | -0.93 | $4.2×10^{-13}$ | -0.99 | $1.5×10^{-6}$ |
| 795 | DACT1 | 2.15 | $4.4×10^{-13}$ | 2.43 | $2.7×10^{-5}$ |
| 796 | NAV1 | -1.35 | $4.5×10^{-13}$ | -1.33 | $2.5×10^{-5}$ |
| 797 | EMP1 | -1.40 | $4.5×10^{-13}$ | -1.38 | $1.0×10^{-6}$ |

| Rank | Gene identifier | Versus all log2FC | Versus all q value | Versus healthy log2FC | Versus healthy q value |
|---|---|---|---|---|---|
| 798 | IBA57 | 0.93 | $4.5×10^{-13}$ | 0.87 | $2.2×10^{-7}$ |
| 799 | LTB4R2 | 1.37 | $4.5×10^{-13}$ | 1.59 | $2.1×10^{-5}$ |
| 800 | ANKRD12 | -1.10 | $4.5×10^{-13}$ | -1.15 | $3.6×10^{-6}$ |
| 801 | ETV5 | -0.72 | $4.6×10^{-13}$ | -0.63 | $4.3×10^{-7}$ |
| 802 | PTGES2 | 1.00 | $4.6×10^{-13}$ | 0.67 | $1.6×10^{-5}$ |
| 803 | PTP4A2P1 | 3.52 | $4.7×10^{-13}$ | 3.00 | $1.3×10^{-4}$ |
| 804 | ENSG00000230615.8 | 1.58 | $4.7×10^{-13}$ | 1.60 | $1.1×10^{-4}$ |
| 805 | ACTR3 | -0.82 | $4.7×10^{-13}$ | -0.96 | $1.7×10^{-6}$ |
| 806 | WDFY3 | -1.13 | $4.7×10^{-13}$ | -1.14 | $7.8×10^{-5}$ |
| 807 | RNF146 | -0.71 | $4.9×10^{-13}$ | -0.63 | $6.9×10^{-5}$ |
| 808 | TAF2 | -0.79 | $4.9×10^{-13}$ | -0.84 | $6.6×10^{-5}$ |
| 809 | CWF19L2 | -0.91 | $5.0×10^{-13}$ | -0.83 | $2.6×10^{-5}$ |
| 810 | GOLGB1 | -0.88 | $5.0×10^{-13}$ | -0.80 | $1.7×10^{-4}$ |
| 811 | WIPF2 | -0.73 | $5.1×10^{-13}$ | -0.67 | $1.8×10^{-5}$ |
| 812 | MIRLET7IHG | 1.20 | $5.1×10^{-13}$ | 1.30 | $1.5×10^{-5}$ |
| 813 | ADNP | -1.00 | $5.4×10^{-13}$ | -1.14 | $1.6×10^{-6}$ |
| 814 | MRPS14 | 0.78 | $5.5×10^{-13}$ | 0.59 | $1.4×10^{-5}$ |
| 815 | NFE2L2 | -1.33 | $5.6×10^{-13}$ | -1.12 | $1.0×10^{-5}$ |
| 816 | CACUL1 | -0.77 | $5.7×10^{-13}$ | -0.62 | $1.2×10^{-4}$ |
| 817 | GJA3 | 1.48 | $5.8×10^{-13}$ | 1.47 | $6.2×10^{-6}$ |
| 818 | KRT16 | 4.01 | $5.8×10^{-13}$ | 4.17 | $7.0×10^{-5}$ |
| 819 | RNF224 | 3.93 | $5.8×10^{-13}$ | 4.84 | $1.7×10^{-6}$ |
| 820 | DYM | -1.00 | $5.8×10^{-13}$ | -1.15 | $8.3×10^{-6}$ |
| 821 | THUMPD1 | 0.82 | $5.9×10^{-13}$ | 0.99 | $8.8×10^{-8}$ |
| 822 | CDKN2AIPNL | 1.11 | $5.9×10^{-13}$ | 0.87 | $5.2×10^{-5}$ |
| 823 | HOXB9 | 2.84 | $5.9×10^{-13}$ | 4.18 | $1.5×10^{-5}$ |
| 824 | RAD23B | -0.82 | $6.0×10^{-13}$ | -0.87 | $4.4×10^{-5}$ |
| 825 | MPV17L2 | 1.56 | $6.0×10^{-13}$ | 1.84 | $2.2×10^{-5}$ |
| 826 | ENSG00000223356.1 | 3.29 | $6.1×10^{-13}$ | 3.43 | $9.3×10^{-5}$ |
| 827 | ENSG00000258311.5 | 1.96 | $6.1×10^{-13}$ | 1.58 | $6.0×10^{-8}$ |
| 828 | BRMS1 | 0.91 | $6.1×10^{-13}$ | 1.00 | $1.1×10^{-4}$ |
| 829 | YWHAZ | -0.83 | $6.2×10^{-13}$ | -0.94 | $8.7×10^{-7}$ |
| 830 | HMGN4 | 0.86 | $6.2×10^{-13}$ | 0.69 | $3.2×10^{-6}$ |
| 831 | CEP290 | -1.02 | $6.4×10^{-13}$ | -1.10 | $1.2×10^{-5}$ |
| 832 | ENSG00000289523.1 | 1.20 | $6.4×10^{-13}$ | 1.32 | $1.2×10^{-5}$ |
| 833 | SDR39U1 | 0.81 | $6.4×10^{-13}$ | 0.73 | $1.2×10^{-6}$ |
| 834 | TMEM253 | 2.33 | $6.4×10^{-13}$ | 1.61 | $3.3×10^{-4}$ |
| 835 | ENSG00000280140.1 | 3.43 | $6.5×10^{-13}$ | 3.54 | $1.1×10^{-5}$ |
| 836 | SLC10A3 | 1.19 | $6.6×10^{-13}$ | 0.91 | $7.6×10^{-6}$ |
| 837 | ZNF324 | 0.83 | $6.7×10^{-13}$ | 0.86 | $2.7×10^{-7}$ |
| 838 | POP4 | 0.64 | $6.7×10^{-13}$ | 0.54 | $1.9×10^{-4}$ |
| 839 | MCPH1 | -0.86 | $6.7×10^{-13}$ | -0.85 | $7.0×10^{-6}$ |
| 840 | MC4R | 3.80 | $6.8×10^{-13}$ | 2.19 | 0.002 |
| 841 | NKX2-5 | 3.66 | $6.8×10^{-13}$ | 4.71 | $1.2×10^{-6}$ |
| 842 | ORAI1 | 0.94 | $6.8×10^{-13}$ | 0.84 | $7.3×10^{-5}$ |
| 843 | TENT2 | -1.08 | $7.0×10^{-13}$ | -0.99 | $1.8×10^{-5}$ |
| 844 | ASTN1 | 3.44 | $7.0×10^{-13}$ | 5.25 | $5.4×10^{-7}$ |
| 845 | ENSG00000245317.2 | 1.91 | $7.0×10^{-13}$ | 1.59 | $2.9×10^{-4}$ |
| 846 | ZNF408 | 0.95 | $7.1×10^{-13}$ | 1.11 | $3.9×10^{-5}$ |
| 847 | TASOR | -1.14 | $7.4×10^{-13}$ | -1.34 | $7.4×10^{-6}$ |

| Rank | Gene identifier | Versus all log2FC | Versus all q value | Versus healthy log2FC | Versus healthy q value |
|---|---|---|---|---|---|
| 848 | SPG11 | -1.11 | $7.5×10^{-13}$ | -1.10 | $1.4×10^{-5}$ |
| 849 | TMED8 | 0.89 | $7.5×10^{-13}$ | 1.01 | $4.1×10^{-7}$ |
| 850 | MYO15A | 1.87 | $7.5×10^{-13}$ | 2.39 | $6.3×10^{-6}$ |
| 851 | NSD1 | -1.11 | $7.6×10^{-13}$ | -1.18 | $3.0×10^{-6}$ |
| 852 | INKA2 | 2.00 | $7.7×10^{-13}$ | 1.84 | $1.7×10^{-7}$ |
| 853 | VPS4B | -0.96 | $7.9×10^{-13}$ | -0.96 | $1.5×10^{-5}$ |
| 854 | CNOT10 | -0.99 | $8.0×10^{-13}$ | -0.93 | $5.9×10^{-5}$ |
| 855 | BPTF | -0.81 | $8.0×10^{-13}$ | -0.95 | $5.9×10^{-5}$ |
| 856 | DPYD | -1.52 | $8.1×10^{-13}$ | -1.44 | $1.6×10^{-5}$ |
| 857 | CLASP1-AS1 | 3.63 | $8.2×10^{-13}$ | 4.05 | $2.3×10^{-6}$ |
| 858 | EP300 | -1.14 | $8.3×10^{-13}$ | -0.94 | $1.4×10^{-4}$ |
| 859 | HCN4 | 3.38 | $8.4×10^{-13}$ | 3.54 | $2.1×10^{-5}$ |
| 860 | ULBP1 | 2.81 | $8.5×10^{-13}$ | 2.73 | $7.5×10^{-5}$ |
| 861 | TSHZ3 | -1.16 | $8.7×10^{-13}$ | -0.85 | $1.4×10^{-5}$ |
| 862 | SLC4A11 | 1.21 | $8.8×10^{-13}$ | 1.22 | $8.5×10^{-7}$ |
| 863 | HMGN3-AS1 | 1.14 | $8.8×10^{-13}$ | 0.84 | $4.2×10^{-5}$ |
| 864 | LINC02014 | 2.38 | $8.9×10^{-13}$ | 2.80 | $3.9×10^{-5}$ |
| 865 | FNDC7 | 3.77 | $9.1×10^{-13}$ | 3.96 | $6.5×10^{-6}$ |
| 866 | TSC22D3 | 1.95 | $9.1×10^{-13}$ | 1.43 | $6.7×10^{-6}$ |
| 867 | YLPM1 | -1.01 | $9.1×10^{-13}$ | -1.05 | $8.3×10^{-5}$ |
| 868 | GPR85 | 1.91 | $9.2×10^{-13}$ | 2.10 | $2.5×10^{-7}$ |
| 869 | LINC02643 | 3.28 | $9.4×10^{-13}$ | 3.41 | $8.4×10^{-5}$ |
| 870 | PIGH | 0.99 | $9.4×10^{-13}$ | 0.94 | $5.1×10^{-5}$ |
| 871 | ENSG00000235563.1 | 3.68 | $9.5×10^{-13}$ | 4.86 | $6.6×10^{-7}$ |
| 872 | FIP1L1 | -0.84 | $9.6×10^{-13}$ | -0.92 | $2.3×10^{-6}$ |
| 873 | NEMF | -0.83 | $9.7×10^{-13}$ | -0.98 | $7.8×10^{-6}$ |
| 874 | LINC01354 | 2.80 | $9.7×10^{-13}$ | 4.26 | $4.5×10^{-6}$ |
| 875 | ENSG00000266995.1 | 3.54 | $1.0×10^{-12}$ | 2.29 | 0.004 |
| 876 | DCUN1D4 | -1.03 | $1.0×10^{-12}$ | -0.98 | $4.1×10^{-5}$ |
| 877 | TFG | -1.00 | $1.1×10^{-12}$ | -0.86 | $2.4×10^{-6}$ |
| 878 | ZC3H8 | 0.94 | $1.1×10^{-12}$ | 1.12 | $2.5×10^{-6}$ |
| 879 | NR1I2 | 3.74 | $1.1×10^{-12}$ | 4.77 | $1.3×10^{-7}$ |
| 880 | ENSG00000177340.5 | 3.53 | $1.1×10^{-12}$ | 3.18 | $3.0×10^{-4}$ |
| 881 | TFCP2 | -0.86 | $1.1×10^{-12}$ | -0.89 | $8.7×10^{-5}$ |
| 882 | ENSG00000272056.1 | 3.32 | $1.1×10^{-12}$ | 4.09 | $2.7×10^{-6}$ |
| 883 | CAPN7 | -0.91 | $1.1×10^{-12}$ | -0.81 | $3.2×10^{-5}$ |
| 884 | SEC14L2 | 1.07 | $1.1×10^{-12}$ | 0.82 | $2.3×10^{-4}$ |
| 885 | EFNB1 | 1.59 | $1.1×10^{-12}$ | 1.17 | $1.5×10^{-6}$ |
| 886 | SEC24B | -0.85 | $1.2×10^{-12}$ | -0.80 | $1.4×10^{-4}$ |
| 887 | FRYL | -1.32 | $1.2×10^{-12}$ | -1.31 | $8.3×10^{-5}$ |
| 888 | ERCC6L2 | -0.78 | $1.2×10^{-12}$ | -0.78 | $1.4×10^{-4}$ |
| 889 | ENSG00000289486.1 | 1.64 | $1.2×10^{-12}$ | 1.68 | $1.2×10^{-4}$ |
| 890 | TRIP12 | -1.15 | $1.3×10^{-12}$ | -0.93 | $2.0×10^{-5}$ |
| 891 | SRM | 1.06 | $1.3×10^{-12}$ | 0.76 | $1.4×10^{-4}$ |
| 892 | APBB2 | -0.99 | $1.3×10^{-12}$ | -0.80 | $6.2×10^{-5}$ |
| 893 | FER | -1.28 | $1.3×10^{-12}$ | -1.32 | $4.2×10^{-5}$ |
| 894 | ASXL2 | -1.05 | $1.3×10^{-12}$ | -0.94 | $1.4×10^{-4}$ |
| 895 | BICC1 | -1.59 | $1.3×10^{-12}$ | -1.58 | $8.1×10^{-5}$ |
| 896 | L3MBTL2-AS1 | 2.82 | $1.3×10^{-12}$ | 3.32 | $2.2×10^{-6}$ |
| 897 | ZNF776 | -1.10 | $1.3×10^{-12}$ | -0.85 | $1.2×10^{-5}$ |

| Rank | Gene identifier | Versus all log2FC | Versus all q value | Versus healthy log2FC | Versus healthy q value |
| --- | --- | --- | --- | --- | --- |
| 898 | PPP1R21 | -0.65 | $1.4×10^{-12}$ | -0.69 | $7.9×10^{-5}$ |
| 899 | WDR74 | 1.09 | $1.4×10^{-12}$ | 1.39 | $9.8×10^{-6}$ |
| 900 | FUT3 | 4.24 | $1.4×10^{-12}$ | 4.19 | $1.6×10^{-4}$ |
| 901 | ANKRD17 | -1.14 | $1.4×10^{-12}$ | -0.97 | $6.1×10^{-5}$ |
| 902 | AATBC | 3.05 | $1.4×10^{-12}$ | 2.45 | $3.9×10^{-6}$ |
| 903 | SENP6 | -0.75 | $1.4×10^{-12}$ | -0.86 | $2.7×10^{-5}$ |
| 904 | ENSG00000277938.1 | 2.52 | $1.4×10^{-12}$ | 2.28 | $2.4×10^{-4}$ |
| 905 | STAG2 | -0.93 | $1.4×10^{-12}$ | -1.06 | $2.0×10^{-6}$ |
| 906 | IQCN | 1.95 | $1.4×10^{-12}$ | 1.52 | 0.003 |
| 907 | ANKLE2 | -0.68 | $1.4×10^{-12}$ | -0.56 | $2.8×10^{-5}$ |
| 908 | ENSG00000287089.1 | 4.19 | $1.4×10^{-12}$ | 4.64 | $1.9×10^{-5}$ |
| 909 | NXN | -1.01 | $1.5×10^{-12}$ | -1.06 | $6.7×10^{-7}$ |
| 910 | ZC3H18 | -0.55 | $1.5×10^{-12}$ | -0.51 | $4.2×10^{-5}$ |
| 911 | POT1 | -1.19 | $1.5×10^{-12}$ | -1.31 | $4.8×10^{-6}$ |
| 912 | TECPR2 | -0.76 | $1.5×10^{-12}$ | -0.77 | $4.6×10^{-5}$ |
| 913 | LINC00634 | 3.03 | $1.6×10^{-12}$ | 3.52 | $1.9×10^{-5}$ |
| 914 | UBE2K | -0.86 | $1.6×10^{-12}$ | -0.70 | $2.2×10^{-5}$ |
| 915 | ARHGEF18 | -0.91 | $1.7×10^{-12}$ | -0.91 | $9.8×10^{-7}$ |
| 916 | ECD | -1.24 | $1.7×10^{-12}$ | -1.04 | $5.1×10^{-6}$ |
| 917 | MTA2 | 0.65 | $1.7×10^{-12}$ | 0.65 | $1.5×10^{-5}$ |
| 918 | H3-2 | 1.22 | $1.7×10^{-12}$ | 1.57 | $2.3×10^{-7}$ |
| 919 | PHF1 | 0.60 | $1.7×10^{-12}$ | 0.56 | $2.3×10^{-5}$ |
| 920 | LINC01046 | 3.72 | $1.7×10^{-12}$ | 3.46 | $5.4×10^{-4}$ |
| 921 | REV3L | -2.03 | $1.8×10^{-12}$ | -2.11 | $1.1×10^{-5}$ |
| 922 | KDM5A | -1.26 | $1.8×10^{-12}$ | -0.97 | $8.5×10^{-6}$ |
| 923 | ENSG00000267575.8 | 0.91 | $1.8×10^{-12}$ | 0.79 | $7.8×10^{-6}$ |
| 924 | ENSG00000260081.2 | 2.62 | $1.8×10^{-12}$ | 2.21 | $7.9×10^{-6}$ |
| 925 | ENSG00000260776.6 | 3.42 | $1.9×10^{-12}$ | 4.28 | $1.9×10^{-5}$ |
| 926 | UBP1 | -0.80 | $1.9×10^{-12}$ | -0.65 | $1.4×10^{-5}$ |
| 927 | SNHG10 | 1.30 | $1.9×10^{-12}$ | 1.63 | $6.9×10^{-6}$ |
| 928 | PERP | 0.63 | $1.9×10^{-12}$ | 0.43 | $1.1×10^{-4}$ |
| 929 | H2BC20P | 1.37 | $2.0×10^{-12}$ | 1.35 | $6.9×10^{-7}$ |
| 930 | ELP5 | 0.59 | $2.0×10^{-12}$ | 0.43 | 0.002 |
| 931 | SULT4A1 | 1.53 | $2.1×10^{-12}$ | 1.59 | $1.5×10^{-6}$ |
| 932 | FFAR1 | 4.03 | $2.1×10^{-12}$ | 4.33 | $1.9×10^{-5}$ |
| 933 | DIRAS3 | 2.46 | $2.1×10^{-12}$ | 3.75 | $2.3×10^{-6}$ |
| 934 | MED6 | -1.25 | $2.1×10^{-12}$ | -1.00 | $2.5×10^{-6}$ |
| 935 | HERPUD2 | -0.68 | $2.2×10^{-12}$ | -0.74 | $3.8×10^{-5}$ |
| 936 | RFX7 | -0.92 | $2.2×10^{-12}$ | -1.04 | $2.9×10^{-5}$ |
| 937 | MIR222HG | -1.68 | $2.2×10^{-12}$ | -1.62 | $5.7×10^{-7}$ |
| 938 | CFAP20 | 1.46 | $2.2×10^{-12}$ | 1.44 | $1.7×10^{-6}$ |
| 939 | CDC42SE1 | 0.74 | $2.2×10^{-12}$ | 1.01 | $1.6×10^{-8}$ |
| 940 | LRRTM2 | 3.73 | $2.2×10^{-12}$ | 5.88 | $3.6×10^{-7}$ |
| 941 | TRUB1 | 0.75 | $2.2×10^{-12}$ | 0.65 | $1.2×10^{-6}$ |
| 942 | ARMC8 | -1.07 | $2.3×10^{-12}$ | -0.88 | $1.5×10^{-5}$ |
| 943 | SLURP2 | 3.52 | $2.3×10^{-12}$ | 3.56 | 0.004 |
| 944 | SCAF8 | -0.94 | $2.3×10^{-12}$ | -0.75 | $2.5×10^{-5}$ |
| 945 | PTK2 | -0.96 | $2.4×10^{-12}$ | -0.99 | $4.1×10^{-5}$ |
| 946 | CREB1 | -1.06 | $2.4×10^{-12}$ | -0.95 | $7.4×10^{-5}$ |
| 947 | PRKCQ-AS1 | 3.65 | $2.4×10^{-12}$ | 4.51 | $8.4×10^{-7}$ |

| Rank | Gene identifier | Versus all log2FC | Versus all q value | Versus healthy log2FC | Versus healthy q value |
|---|---|---|---|---|---|
| 948 | ENSG00000275236.1 | 3.34 | $2.4×10^{-12}$ | 3.33 | $1.7×10^{-5}$ |
| 949 | FAM242C | 3.46 | $2.5×10^{-12}$ | 3.48 | $1.2×10^{-5}$ |
| 950 | SAP18 | 0.81 | $2.5×10^{-12}$ | 1.00 | $5.2×10^{-7}$ |
| 951 | DYNLL1 | 0.95 | $2.5×10^{-12}$ | 0.80 | $1.0×10^{-5}$ |
| 952 | WASL | -0.90 | $2.5×10^{-12}$ | -0.76 | $8.6×10^{-5}$ |
| 953 | ENSG00000272702.1 | 1.84 | $2.5×10^{-12}$ | 1.81 | $3.3×10^{-4}$ |
| 954 | NBAT1 | 3.81 | $2.6×10^{-12}$ | 4.24 | $1.6×10^{-5}$ |
| 955 | SEC11C | 0.96 | $2.6×10^{-12}$ | 1.06 | $2.4×10^{-5}$ |
| 956 | RPUSD4 | -0.84 | $2.6×10^{-12}$ | -0.91 | $9.4×10^{-6}$ |
| 957 | MED9 | 0.80 | $2.6×10^{-12}$ | 0.93 | $2.7×10^{-6}$ |
| 958 | ENSG00000285867.1 | 1.47 | $2.7×10^{-12}$ | 1.30 | $5.7×10^{-4}$ |
| 959 | PCGF3 | -0.73 | $2.8×10^{-12}$ | -0.71 | $2.9×10^{-5}$ |
| 960 | EMC6 | 1.18 | $2.8×10^{-12}$ | 1.24 | $3.0×10^{-5}$ |
| 961 | DHX40 | -0.83 | $2.9×10^{-12}$ | -0.89 | $3.3×10^{-5}$ |
| 962 | METTL15 | -1.02 | $2.9×10^{-12}$ | -1.14 | $6.9×10^{-6}$ |
| 963 | RINT1 | -0.65 | $2.9×10^{-12}$ | -0.58 | $3.4×10^{-5}$ |
| 964 | TSSK3 | 3.20 | $2.9×10^{-12}$ | 4.35 | $5.6×10^{-7}$ |
| 965 | SNAI3 | 3.28 | $3.0×10^{-12}$ | 4.01 | $4.6×10^{-6}$ |
| 966 | ZEB1 | -1.16 | $3.0×10^{-12}$ | -1.40 | $1.7×10^{-6}$ |
| 967 | SF3B2 | -0.49 | $3.1×10^{-12}$ | -0.48 | $4.2×10^{-7}$ |
| 968 | WIPI1 | -1.14 | $3.1×10^{-12}$ | -0.92 | $1.9×10^{-4}$ |
| 969 | DENND6A | -1.29 | $3.1×10^{-12}$ | -1.28 | $3.7×10^{-5}$ |
| 970 | NME6 | 1.21 | $3.1×10^{-12}$ | 1.18 | $1.4×10^{-7}$ |
| 971 | UBE2E2 | -0.90 | $3.2×10^{-12}$ | -0.94 | $1.1×10^{-5}$ |
| 972 | SUPT20H | -1.00 | $3.2×10^{-12}$ | -0.94 | $1.8×10^{-6}$ |
| 973 | SIN3A | -1.13 | $3.2×10^{-12}$ | -0.94 | $6.2×10^{-6}$ |
| 974 | PAQR7 | 1.50 | $3.2×10^{-12}$ | 1.31 | $1.6×10^{-7}$ |
| 975 | RBMS3 | -2.13 | $3.2×10^{-12}$ | -1.85 | $1.7×10^{-6}$ |
| 976 | MCHR1 | 2.83 | $3.3×10^{-12}$ | 3.00 | $1.6×10^{-4}$ |
| 977 | IGSF22-AS1 | 3.62 | $3.3×10^{-12}$ | 4.49 | $4.2×10^{-6}$ |
| 978 | NUP37 | -0.98 | $3.3×10^{-12}$ | -1.16 | $1.8×10^{-5}$ |
| 979 | RUFY3 | -0.76 | $3.3×10^{-12}$ | -0.62 | 0.001 |
| 980 | NOP10 | 0.68 | $3.3×10^{-12}$ | 0.67 | $1.4×10^{-4}$ |
| 981 | CEPT1 | -0.55 | $3.3×10^{-12}$ | -0.54 | $3.5×10^{-4}$ |
| 982 | CYSRT1 | 2.27 | $3.3×10^{-12}$ | 1.90 | $3.9×10^{-5}$ |
| 983 | LRRC37A3 | 1.06 | $3.3×10^{-12}$ | 1.29 | $4.3×10^{-7}$ |
| 984 | FXR1 | -0.75 | $3.4×10^{-12}$ | -0.84 | $1.7×10^{-5}$ |
| 985 | ENSG00000270182.1 | 3.25 | $3.4×10^{-12}$ | 3.45 | $1.3×10^{-5}$ |
| 986 | WASH2P | 0.83 | $3.4×10^{-12}$ | 0.93 | $5.4×10^{-7}$ |
| 987 | ENSG00000204758.8 | 2.72 | $3.4×10^{-12}$ | 2.55 | $2.5×10^{-5}$ |
| 988 | ENSG00000260342.2 | 3.29 | $3.6×10^{-12}$ | 5.41 | $8.6×10^{-5}$ |
| 989 | ZKSCAN2 | 0.97 | $3.6×10^{-12}$ | 1.22 | $4.6×10^{-8}$ |
| 990 | TRPM7 | -0.85 | $3.6×10^{-12}$ | -0.95 | $6.4×10^{-5}$ |
| 991 | IGFL1P1 | 3.15 | $3.7×10^{-12}$ | 3.26 | $7.9×10^{-6}$ |
| 992 | ATXN1 | -1.25 | $3.7×10^{-12}$ | -1.24 | $3.5×10^{-6}$ |
| 993 | ATRIP | 0.91 | $3.8×10^{-12}$ | 0.95 | $1.1×10^{-4}$ |
| 994 | ACAP2 | -0.99 | $3.9×10^{-12}$ | -1.18 | $4.4×10^{-5}$ |
| 995 | BCAR4 | 2.86 | $3.9×10^{-12}$ | 3.10 | $6.0×10^{-5}$ |
| 996 | ENSG00000285589.1 | 1.04 | $3.9×10^{-12}$ | 1.29 | $3.3×10^{-5}$ |
| 997 | TM4SF18 | 3.58 | $3.9×10^{-12}$ | 3.55 | $7.8×10^{-5}$ |

| Rank | Gene identifier | Versus all log2FC | Versus all q value | Versus healthy log2FC | Versus healthy q value |
|---|---|---|---|---|---|
| 998 | RIC1 | -1.05 | $3.9×10^{-12}$ | -0.94 | $9.8×10^{-5}$ |
| 999 | ARHGEF7 | -0.79 | $3.9×10^{-12}$ | -0.78 | $1.7×10^{-4}$ |
| 1000 | CHST1 | 1.78 | $3.9×10^{-12}$ | 1.79 | 0.003 |
| 1001 | ZMYM2 | -1.07 | $3.9×10^{-12}$ | -1.13 | $5.9×10^{-5}$ |
| 1002 | PEAK1 | -1.19 | $4.0×10^{-12}$ | -1.38 | $6.8×10^{-5}$ |
| 1003 | JAG2 | 2.07 | $4.0×10^{-12}$ | 2.27 | $1.2×10^{-5}$ |
| 1004 | RHOD | 1.33 | $4.1×10^{-12}$ | 0.80 | $4.2×10^{-5}$ |
| 1005 | WWP2 | -0.67 | $4.1×10^{-12}$ | -0.65 | $5.9×10^{-6}$ |
| 1006 | CARMIL1 | -1.20 | $4.2×10^{-12}$ | -1.46 | $2.9×10^{-6}$ |
| 1007 | HOTAIR | 1.47 | $4.2×10^{-12}$ | 1.59 | $1.4×10^{-5}$ |
| 1008 | ENSG00000204802.3 | 1.42 | $4.3×10^{-12}$ | 1.49 | $2.1×10^{-5}$ |
| 1009 | SON | -1.13 | $4.3×10^{-12}$ | -0.86 | $1.3×10^{-5}$ |
| 1010 | ENSG00000247679.3 | 1.42 | $4.3×10^{-12}$ | 1.93 | $3.9×10^{-5}$ |
| 1011 | RPL23AP82 | 1.60 | $4.5×10^{-12}$ | 1.05 | $7.7×10^{-6}$ |
| 1012 | FAM86C1P | 1.37 | $4.6×10^{-12}$ | 1.08 | $5.4×10^{-7}$ |
| 1013 | TMEM126B | 0.66 | $4.6×10^{-12}$ | 0.61 | $6.9×10^{-6}$ |
| 1014 | CHST10 | 1.08 | $4.6×10^{-12}$ | 0.93 | $4.5×10^{-6}$ |
| 1015 | SPIN4 | 1.15 | $4.6×10^{-12}$ | 0.62 | $8.5×10^{-4}$ |
| 1016 | SLC25A4 | 1.13 | $4.8×10^{-12}$ | 0.93 | $6.6×10^{-6}$ |
| 1017 | HTR7 | 2.01 | $4.8×10^{-12}$ | 2.17 | $2.2×10^{-5}$ |
| 1018 | FOXJ3 | -0.91 | $4.9×10^{-12}$ | -0.70 | $2.7×10^{-5}$ |
| 1019 | QRICH1 | -0.82 | $5.0×10^{-12}$ | -0.81 | $5.5×10^{-7}$ |
| 1020 | PNPO | 0.68 | $5.0×10^{-12}$ | 0.55 | $3.1×10^{-5}$ |
| 1021 | AQR | -0.85 | $5.0×10^{-12}$ | -0.93 | $1.2×10^{-4}$ |
| 1022 | WDR70 | -1.23 | $5.1×10^{-12}$ | -1.49 | $4.9×10^{-6}$ |
| 1023 | MGA | -1.26 | $5.2×10^{-12}$ | -1.01 | $3.8×10^{-4}$ |
| 1024 | CLIP2 | -0.82 | $5.2×10^{-12}$ | -0.81 | $1.8×10^{-6}$ |
| 1025 | ENSG00000289537.1 | 2.50 | $5.4×10^{-12}$ | 2.90 | $6.3×10^{-5}$ |
| 1026 | FBXO38 | -0.75 | $5.5×10^{-12}$ | -0.74 | $1.4×10^{-4}$ |
| 1027 | DYNLT3 | 1.05 | $5.5×10^{-12}$ | 0.87 | $7.3×10^{-7}$ |
| 1028 | PHRF1 | -0.93 | $5.5×10^{-12}$ | -0.80 | $6.3×10^{-6}$ |
| 1029 | NBAS | -0.84 | $5.6×10^{-12}$ | -1.07 | $3.4×10^{-6}$ |
| 1030 | SMIM20 | 0.95 | $5.7×10^{-12}$ | 0.79 | $4.9×10^{-6}$ |
| 1031 | TGFA | 2.43 | $5.7×10^{-12}$ | 2.88 | $4.6×10^{-5}$ |
| 1032 | U2SURP | -1.07 | $5.8×10^{-12}$ | -0.81 | $1.1×10^{-5}$ |
| 1033 | CAMK2D | -1.35 | $5.8×10^{-12}$ | -1.18 | $7.0×10^{-6}$ |
| 1034 | FDX1P1 | 2.99 | $5.8×10^{-12}$ | 3.00 | $3.1×10^{-4}$ |
| 1035 | ENSG00000289506.1 | 4.09 | $6.2×10^{-12}$ | 5.39 | $2.2×10^{-7}$ |
| 1036 | ATXN3 | -1.08 | $6.2×10^{-12}$ | -0.98 | $3.8×10^{-5}$ |
| 1037 | NFAT5 | -1.47 | $6.2×10^{-12}$ | -1.24 | $1.1×10^{-4}$ |
| 1038 | SETX | -1.73 | $6.3×10^{-12}$ | -1.37 | $1.8×10^{-5}$ |
| 1039 | AKAP1-DT | 2.18 | $6.4×10^{-12}$ | 1.44 | $3.4×10^{-4}$ |
| 1040 | TRMT5 | 0.92 | $6.4×10^{-12}$ | 0.80 | $5.7×10^{-6}$ |
| 1041 | ZNF629 | 0.71 | $6.5×10^{-12}$ | 0.87 | $1.1×10^{-6}$ |
| 1042 | DCAF1 | -0.91 | $6.6×10^{-12}$ | -0.75 | $1.6×10^{-5}$ |
| 1043 | TMEM38A | 1.50 | $6.7×10^{-12}$ | 1.38 | $3.1×10^{-5}$ |
| 1044 | NANOS1 | 2.53 | $6.7×10^{-12}$ | 2.52 | $2.3×10^{-5}$ |
| 1045 | PSMG2 | -1.20 | $6.7×10^{-12}$ | -1.02 | $2.0×10^{-5}$ |
| 1046 | LINC02777 | 1.91 | $6.7×10^{-12}$ | 1.55 | $2.8×10^{-4}$ |
| 1047 | USP16 | -0.73 | $6.8×10^{-12}$ | -0.69 | $5.7×10^{-5}$ |

| Rank | Gene identifier | Versus all log2FC | Versus all q value | Versus healthy log2FC | Versus healthy q value |
| --- | --- | --- | --- | --- | --- |
| 1048 | ABCB7 | -0.83 | $6.8×10^{-12}$ | -0.85 | $2.8×10^{-5}$ |
| 1049 | RAB10 | -0.71 | $6.9×10^{-12}$ | -0.75 | $1.2×10^{-5}$ |
| 1050 | KDM4C | -1.31 | $6.9×10^{-12}$ | -1.13 | $4.2×10^{-6}$ |
| 1051 | CTNNB1 | -0.62 | $7.0×10^{-12}$ | -0.54 | $2.1×10^{-5}$ |
| 1052 | NUTM2E | 1.43 | $7.0×10^{-12}$ | 1.31 | 0.002 |
| 1053 | FBXL3 | -0.75 | $7.0×10^{-12}$ | -0.80 | $3.8×10^{-5}$ |
| 1054 | H4C5 | 3.34 | $7.0×10^{-12}$ | 3.89 | $7.9×10^{-5}$ |
| 1055 | HCG15 | 2.62 | $7.1×10^{-12}$ | 2.17 | $7.1×10^{-6}$ |
| 1056 | ENSG00000261071.1 | 2.11 | $7.1×10^{-12}$ | 2.22 | $8.4×10^{-5}$ |
| 1057 | MDC1-AS1 | 3.39 | $7.1×10^{-12}$ | 3.39 | $7.3×10^{-4}$ |
| 1058 | MUS81 | -0.75 | $7.2×10^{-12}$ | -0.82 | $5.4×10^{-7}$ |
| 1059 | AFMID | 1.70 | $7.2×10^{-12}$ | 1.01 | $3.1×10^{-6}$ |
| 1060 | NVL | -0.85 | $7.2×10^{-12}$ | -0.75 | $3.6×10^{-5}$ |
| 1061 | GADD45GIP1 | 0.63 | $7.3×10^{-12}$ | 0.51 | $8.2×10^{-4}$ |
| 1062 | SDHAF4 | 1.16 | $7.4×10^{-12}$ | 0.80 | $5.1×10^{-5}$ |
| 1063 | LCE1E | 2.40 | $7.4×10^{-12}$ | 2.62 | $3.1×10^{-5}$ |
| 1064 | ENSG00000230551.4 | -1.20 | $7.4×10^{-12}$ | -0.80 | $8.6×10^{-4}$ |
| 1065 | ENSG00000278291.1 | 1.68 | $7.5×10^{-12}$ | 1.18 | $2.5×10^{-5}$ |
| 1066 | ABI1 | -0.68 | $7.5×10^{-12}$ | -0.63 | $5.8×10^{-5}$ |
| 1067 | H2AC13 | 2.90 | $7.6×10^{-12}$ | 2.55 | $1.6×10^{-4}$ |
| 1068 | ZDHHC17 | -0.94 | $7.6×10^{-12}$ | -0.81 | 0.001 |
| 1069 | DIS3L2 | -1.03 | $7.7×10^{-12}$ | -0.99 | $3.1×10^{-5}$ |
| 1070 | ARFIP1 | -0.58 | $7.7×10^{-12}$ | -0.69 | $1.2×10^{-5}$ |
| 1071 | TEX30 | 1.11 | $7.7×10^{-12}$ | 0.92 | $2.6×10^{-5}$ |
| 1072 | KCNK2 | -1.71 | $7.8×10^{-12}$ | -1.60 | $3.0×10^{-6}$ |
| 1073 | WDR11 | -0.71 | $7.8×10^{-12}$ | -0.68 | $3.0×10^{-5}$ |
| 1074 | SBNO2 | -1.49 | $7.9×10^{-12}$ | -1.04 | $6.5×10^{-7}$ |
| 1075 | TRIM29 | 2.01 | $7.9×10^{-12}$ | 1.49 | $5.1×10^{-4}$ |
| 1076 | RSF1 | -1.19 | $7.9×10^{-12}$ | -0.88 | $1.2×10^{-5}$ |
| 1077 | IGF2BP2 | -1.17 | $8.0×10^{-12}$ | -1.18 | $1.4×10^{-5}$ |
| 1078 | MLLT10 | -1.04 | $8.0×10^{-12}$ | -1.10 | $2.5×10^{-5}$ |
| 1079 | LINC01094 | 1.45 | $8.1×10^{-12}$ | 1.45 | $3.1×10^{-6}$ |
| 1080 | FGL2 | 2.89 | $8.1×10^{-12}$ | 2.89 | $3.1×10^{-6}$ |
| 1081 | ANKHD1 | -1.27 | $8.1×10^{-12}$ | -1.06 | $1.2×10^{-5}$ |
| 1082 | SYNCRIP | -1.02 | $8.2×10^{-12}$ | -0.99 | $4.2×10^{-6}$ |
| 1083 | KYAT3 | -0.67 | $8.2×10^{-12}$ | -0.71 | $2.5×10^{-5}$ |
| 1084 | GNRH1 | 1.66 | $8.3×10^{-12}$ | 1.89 | $1.1×10^{-5}$ |
| 1085 | PHB | 0.72 | $8.3×10^{-12}$ | 0.50 | 0.002 |
| 1086 | APEX2 | 0.83 | $8.4×10^{-12}$ | 0.72 | $5.6×10^{-5}$ |
| 1087 | ENSG00000277324.1 | 3.25 | $8.6×10^{-12}$ | 4.74 | $9.3×10^{-7}$ |
| 1088 | YAP1 | -0.81 | $8.8×10^{-12}$ | -0.64 | $1.7×10^{-5}$ |
| 1089 | ZNF721 | -1.05 | $9.0×10^{-12}$ | -0.98 | $3.0×10^{-5}$ |
| 1090 | CAVIN2 | 2.46 | $9.1×10^{-12}$ | 2.01 | $1.8×10^{-8}$ |
| 1091 | WWTR1 | -0.78 | $9.3×10^{-12}$ | -0.75 | $7.0×10^{-5}$ |
| 1092 | SLC10A7 | -1.13 | $9.3×10^{-12}$ | -1.08 | $3.0×10^{-5}$ |
| 1093 | MUC19 | 3.43 | $9.3×10^{-12}$ | 3.64 | $7.5×10^{-5}$ |
| 1094 | GPR199P | 2.56 | $9.4×10^{-12}$ | 3.69 | $1.1×10^{-4}$ |
| 1095 | CDK7 | -0.81 | $9.5×10^{-12}$ | -0.71 | $5.0×10^{-5}$ |
| 1096 | PICART1 | 3.02 | $9.6×10^{-12}$ | 2.83 | $5.8×10^{-6}$ |
| 1097 | PMPCB | -0.73 | $9.7×10^{-12}$ | -0.82 | $2.2×10^{-5}$ |

| Rank | Gene identifier | Versus all log2FC | Versus all q value | Versus healthy log2FC | Versus healthy q value |
|---|---|---|---|---|---|
| 1098 | PHF3 | -1.02 | $9.7×10^{-12}$ | -1.04 | $1.6×10^{-4}$ |
| 1099 | CIBAR2 | 3.51 | $9.7×10^{-12}$ | 3.73 | $3.4×10^{-5}$ |
| 1100 | TBX21 | 2.47 | $9.8×10^{-12}$ | 2.43 | 0.004 |
| 1101 | RNF128 | 1.90 | $9.8×10^{-12}$ | 1.03 | $1.8×10^{-4}$ |
| 1102 | ENSG00000286971.1 | 3.63 | $1.0×10^{-11}$ | 2.77 | 0.003 |
| 1103 | MYO1E | -1.15 | $1.0×10^{-11}$ | -1.01 | $7.8×10^{-6}$ |
| 1104 | FNIP1 | -1.54 | $1.0×10^{-11}$ | -1.62 | $4.3×10^{-6}$ |
| 1105 | REM2 | 2.96 | $1.0×10^{-11}$ | 4.37 | $2.6×10^{-4}$ |
| 1106 | SDHD | 0.45 | $1.0×10^{-11}$ | 0.36 | $1.6×10^{-4}$ |
| 1107 | RALGAPA1 | -1.14 | $1.0×10^{-11}$ | -1.15 | $4.3×10^{-5}$ |
| 1108 | TNFRSF10A | 1.28 | $1.0×10^{-11}$ | 1.45 | $3.4×10^{-6}$ |
| 1109 | CIAO2B | 0.84 | $1.0×10^{-11}$ | 1.09 | $4.5×10^{-6}$ |
| 1110 | AFG3L2 | -0.63 | $1.1×10^{-11}$ | -0.72 | $1.1×10^{-5}$ |
| 1111 | GAPVD1 | -0.72 | $1.1×10^{-11}$ | -0.59 | $7.1×10^{-4}$ |
| 1112 | NUP205 | -0.78 | $1.1×10^{-11}$ | -0.73 | $2.8×10^{-5}$ |
| 1113 | LIMK2 | 0.96 | $1.1×10^{-11}$ | 0.83 | $3.7×10^{-7}$ |
| 1114 | ENSG00000289432.1 | 3.23 | $1.2×10^{-11}$ | 4.10 | $3.6×10^{-8}$ |
| 1115 | SLC51B | 3.42 | $1.2×10^{-11}$ | 3.98 | $7.0×10^{-5}$ |
| 1116 | CTDP1 | -0.87 | $1.2×10^{-11}$ | -0.73 | $1.2×10^{-6}$ |
| 1117 | C15ORF62 | 3.00 | $1.2×10^{-11}$ | 3.21 | $7.8×10^{-5}$ |
| 1118 | TUT7 | -1.34 | $1.2×10^{-11}$ | -1.07 | $3.1×10^{-4}$ |
| 1119 | ZNF74 | 1.62 | $1.2×10^{-11}$ | 1.29 | $2.9×10^{-7}$ |
| 1120 | LYNX1-SLURP2 | 2.11 | $1.2×10^{-11}$ | 1.73 | $2.6×10^{-5}$ |
| 1121 | CHFR | -0.83 | $1.2×10^{-11}$ | -0.83 | $2.2×10^{-5}$ |
| 1122 | TBRG4 | 0.76 | $1.2×10^{-11}$ | 0.86 | $1.5×10^{-5}$ |
| 1123 | HNRNPD-DT | 2.18 | $1.3×10^{-11}$ | 2.22 | $2.2×10^{-4}$ |
| 1124 | C16ORF95 | 1.13 | $1.3×10^{-11}$ | 0.94 | $2.1×10^{-4}$ |
| 1125 | MAP2K4 | -0.75 | $1.3×10^{-11}$ | -0.77 | $1.5×10^{-5}$ |
| 1126 | CTIF | -0.85 | $1.3×10^{-11}$ | -0.91 | $2.0×10^{-6}$ |
| 1127 | SEC16A | -0.78 | $1.3×10^{-11}$ | -0.82 | $1.3×10^{-5}$ |
| 1128 | ZNF518A | -1.00 | $1.3×10^{-11}$ | -0.87 | $6.7×10^{-5}$ |
| 1129 | ARPP19 | 0.80 | $1.4×10^{-11}$ | 0.60 | $5.8×10^{-7}$ |
| 1130 | DNAJC5 | -0.53 | $1.4×10^{-11}$ | -0.58 | $5.9×10^{-6}$ |
| 1131 | VAMP2 | 1.29 | $1.4×10^{-11}$ | 1.35 | $4.1×10^{-7}$ |
| 1132 | TSHZ2 | -1.89 | $1.4×10^{-11}$ | -1.68 | $4.2×10^{-5}$ |
| 1133 | SSTR1 | 1.86 | $1.4×10^{-11}$ | 2.03 | $1.7×10^{-8}$ |
| 1134 | SWT1 | -1.56 | $1.4×10^{-11}$ | -1.34 | $1.1×10^{-5}$ |
| 1135 | PIK3R4 | -0.96 | $1.4×10^{-11}$ | -1.06 | $2.5×10^{-5}$ |
| 1136 | PTGES3 | -0.59 | $1.4×10^{-11}$ | -0.55 | $8.1×10^{-6}$ |
| 1137 | PRKCH | 2.57 | $1.4×10^{-11}$ | 3.59 | $4.4×10^{-6}$ |
| 1138 | AEBP2 | -1.22 | $1.5×10^{-11}$ | -1.06 | $7.9×10^{-6}$ |
| 1139 | DMAC2 | 0.71 | $1.5×10^{-11}$ | 0.66 | $7.7×10^{-6}$ |
| 1140 | ARHGAP24 | -1.28 | $1.5×10^{-11}$ | -1.62 | $1.2×10^{-6}$ |
| 1141 | WNT9B | 3.36 | $1.5×10^{-11}$ | 3.79 | $2.3×10^{-5}$ |
| 1142 | KCNJ8 | 1.97 | $1.5×10^{-11}$ | 1.77 | $4.2×10^{-6}$ |
| 1143 | MIEN1 | 1.37 | $1.5×10^{-11}$ | 1.36 | $7.3×10^{-7}$ |
| 1144 | ENSG00000287611.2 | 3.67 | $1.5×10^{-11}$ | 3.74 | $3.7×10^{-4}$ |
| 1145 | LINC00545 | 1.54 | $1.5×10^{-11}$ | 1.47 | $1.7×10^{-4}$ |
| 1146 | FAM71E2 | 3.81 | $1.5×10^{-11}$ | 4.25 | $5.4×10^{-5}$ |
| 1147 | MAPK14 | -0.95 | $1.6×10^{-11}$ | -1.15 | $7.8×10^{-6}$ |

| Rank | Gene identifier | Versus all log2FC | Versus all q value | Versus healthy log2FC | Versus healthy q value |
| --- | --- | --- | --- | --- | --- |
| 1148 | NECTIN1 | 0.98 | $1.6×10^{-11}$ | 0.78 | $3.9×10^{-5}$ |
| 1149 | TSPAN13 | 1.43 | $1.6×10^{-11}$ | 1.12 | $3.0×10^{-5}$ |
| 1150 | LINC00526 | 1.71 | $1.6×10^{-11}$ | 2.03 | $1.8×10^{-5}$ |
| 1151 | ATF7IP | -1.24 | $1.6×10^{-11}$ | -1.17 | $1.9×10^{-5}$ |
| 1152 | SEC23IP | -1.12 | $1.6×10^{-11}$ | -0.93 | $2.0×10^{-5}$ |
| 1153 | PIGP | 0.64 | $1.6×10^{-11}$ | 0.60 | $4.6×10^{-4}$ |
| 1154 | RP9 | 0.67 | $1.7×10^{-11}$ | 0.61 | 0.001 |
| 1155 | FAM183A | 3.52 | $1.7×10^{-11}$ | 3.86 | $2.6×10^{-5}$ |
| 1156 | HMGXB4 | -0.95 | $1.7×10^{-11}$ | -1.02 | $2.0×10^{-5}$ |
| 1157 | DXO | 0.94 | $1.7×10^{-11}$ | 0.74 | $9.3×10^{-5}$ |
| 1158 | P2RY6 | 2.64 | $1.7×10^{-11}$ | 2.33 | $1.1×10^{-5}$ |
| 1159 | ADRA2C | 2.21 | $1.7×10^{-11}$ | 2.30 | $4.0×10^{-4}$ |
| 1160 | C17ORF80 | 0.83 | $1.7×10^{-11}$ | 0.66 | $3.2×10^{-5}$ |
| 1161 | ZNF774 | 1.68 | $1.7×10^{-11}$ | 1.38 | $7.5×10^{-7}$ |
| 1162 | FAM86FP | 1.48 | $1.8×10^{-11}$ | 1.49 | $7.5×10^{-5}$ |
| 1163 | IGF2BP3 | -1.59 | $1.8×10^{-11}$ | -1.57 | $2.2×10^{-5}$ |
| 1164 | EMC3 | 0.47 | $1.8×10^{-11}$ | 0.57 | $7.5×10^{-6}$ |
| 1165 | HNRNPUL2 | -0.95 | $1.8×10^{-11}$ | -0.96 | $1.7×10^{-6}$ |
| 1166 | SOCS6 | -0.93 | $1.8×10^{-11}$ | -0.77 | $2.3×10^{-5}$ |
| 1167 | ENSG00000268460.2 | 3.53 | $1.8×10^{-11}$ | 4.45 | $1.0×10^{-6}$ |
| 1168 | ENSG00000261582.1 | 2.87 | $1.8×10^{-11}$ | 2.75 | $7.2×10^{-6}$ |
| 1169 | SIK2 | -0.91 | $1.9×10^{-11}$ | -0.88 | $6.1×10^{-5}$ |
| 1170 | ENSG00000215014.5 | 2.36 | $1.9×10^{-11}$ | 2.81 | $1.6×10^{-5}$ |
| 1171 | PSMG3 | 0.70 | $1.9×10^{-11}$ | 0.61 | $5.9×10^{-4}$ |
| 1172 | MIR3659HG | 3.70 | $1.9×10^{-11}$ | 3.45 | $5.1×10^{-5}$ |
| 1173 | VCP | -0.52 | $1.9×10^{-11}$ | -0.58 | $4.4×10^{-6}$ |
| 1174 | BTAF1 | -1.08 | $1.9×10^{-11}$ | -0.75 | $2.8×10^{-4}$ |
| 1175 | CRYBG3 | -0.98 | $1.9×10^{-11}$ | -1.03 | $7.8×10^{-5}$ |
| 1176 | FAM193A | -0.77 | $2.0×10^{-11}$ | -0.69 | $1.2×10^{-4}$ |
| 1177 | LINC02076 | 2.50 | $2.0×10^{-11}$ | 2.31 | $2.0×10^{-5}$ |
| 1178 | MSX1 | 1.31 | $2.0×10^{-11}$ | 1.63 | $1.2×10^{-6}$ |
| 1179 | DYRK1A | -0.82 | $2.1×10^{-11}$ | -0.67 | $8.6×10^{-6}$ |
| 1180 | NAT1 | 1.20 | $2.1×10^{-11}$ | 1.15 | $2.8×10^{-5}$ |
| 1181 | KLRA1P | 1.48 | $2.1×10^{-11}$ | 1.90 | $7.6×10^{-6}$ |
| 1182 | HOXC5 | 1.52 | $2.1×10^{-11}$ | 1.35 | $5.0×10^{-5}$ |
| 1183 | MRPL22 | -0.54 | $2.1×10^{-11}$ | -0.54 | $1.3×10^{-5}$ |
| 1184 | ENSG00000286847.1 | 3.35 | $2.1×10^{-11}$ | 2.70 | $6.7×10^{-4}$ |
| 1185 | SLC25A12 | -1.31 | $2.1×10^{-11}$ | -1.51 | $1.7×10^{-5}$ |
| 1186 | TRAM1L1 | 2.17 | $2.2×10^{-11}$ | 1.70 | $2.1×10^{-5}$ |
| 1187 | BRD7 | -0.80 | $2.2×10^{-11}$ | -0.77 | $1.2×10^{-5}$ |
| 1188 | ZNF585B | -1.07 | $2.2×10^{-11}$ | -1.09 | $3.7×10^{-6}$ |
| 1189 | TTC27 | -1.30 | $2.3×10^{-11}$ | -1.26 | $3.6×10^{-6}$ |
| 1190 | LINC01023 | 1.84 | $2.3×10^{-11}$ | 1.54 | $5.9×10^{-5}$ |
| 1191 | MOAP1 | 1.17 | $2.4×10^{-11}$ | 1.23 | $1.1×10^{-6}$ |
| 1192 | TBC1D32 | -1.35 | $2.4×10^{-11}$ | -1.21 | $6.4×10^{-4}$ |
| 1193 | MIB2 | 0.98 | $2.4×10^{-11}$ | 0.80 | $6.2×10^{-5}$ |
| 1194 | DENND4A | -0.99 | $2.4×10^{-11}$ | -0.96 | $4.4×10^{-5}$ |
| 1195 | SPEN | -0.85 | $2.4×10^{-11}$ | -0.66 | $5.2×10^{-4}$ |
| 1196 | ENSG00000274021.1 | 1.92 | $2.4×10^{-11}$ | 1.72 | $9.4×10^{-5}$ |
| 1197 | PIKFYVE | -0.86 | $2.4×10^{-11}$ | -0.69 | $7.5×10^{-4}$ |

| Rank | Gene identifier | Versus all log2FC | Versus all q value | Versus healthy log2FC | Versus healthy q value |
|---|---|---|---|---|---|
| 1198 | MTMR14 | -0.61 | $2.4×10^{-11}$ | -0.78 | $1.6×10^{-7}$ |
| 1199 | BDP1 | -1.13 | $2.4×10^{-11}$ | -1.02 | $5.4×10^{-5}$ |
| 1200 | ENSG00000276612.3 | 4.98 | $2.4×10^{-11}$ | 6.57 | $7.9×10^{-5}$ |
| 1201 | LINC01173 | 3.97 | $2.4×10^{-11}$ | 4.67 | $1.6×10^{-6}$ |
| 1202 | ENSG00000272189.1 | 3.18 | $2.5×10^{-11}$ | 4.58 | $3.7×10^{-6}$ |
| 1203 | ZNF280D | -0.99 | $2.5×10^{-11}$ | -1.00 | $7.4×10^{-5}$ |
| 1204 | KANSL1 | -1.09 | $2.5×10^{-11}$ | -0.76 | $3.3×10^{-5}$ |
| 1205 | LINC01679 | 2.15 | $2.5×10^{-11}$ | 2.81 | $7.5×10^{-6}$ |
| 1206 | RNF4 | -0.77 | $2.5×10^{-11}$ | -0.68 | $4.9×10^{-6}$ |
| 1207 | CACNA1C | -1.12 | $2.5×10^{-11}$ | -1.25 | $4.5×10^{-5}$ |
| 1208 | UBR5 | -1.08 | $2.5×10^{-11}$ | -1.11 | $3.4×10^{-5}$ |
| 1209 | ERI2 | 1.06 | $2.5×10^{-11}$ | 0.70 | $4.1×10^{-6}$ |
| 1210 | H2AC11 | 1.99 | $2.5×10^{-11}$ | 1.77 | $4.9×10^{-5}$ |
| 1211 | TXNDC11 | -0.76 | $2.6×10^{-11}$ | -0.59 | $1.1×10^{-5}$ |
| 1212 | ZBED3 | 2.40 | $2.6×10^{-11}$ | 1.70 | $2.3×10^{-6}$ |
| 1213 | CSPP1 | -1.06 | $2.6×10^{-11}$ | -0.79 | $2.6×10^{-5}$ |
| 1214 | HOXA11 | 1.22 | $2.7×10^{-11}$ | 0.97 | $9.1×10^{-5}$ |
| 1215 | ROCK1P1 | 1.83 | $2.7×10^{-11}$ | 2.27 | $1.2×10^{-7}$ |
| 1216 | SUZ12 | -0.94 | $2.7×10^{-11}$ | -0.82 | $8.8×10^{-6}$ |
| 1217 | KIF13A | -0.80 | $2.7×10^{-11}$ | -1.00 | $3.1×10^{-6}$ |
| 1218 | ENSG00000285569.3 | 3.34 | $2.8×10^{-11}$ | 4.12 | $3.9×10^{-6}$ |
| 1219 | TAX1BP3 | 0.83 | $2.8×10^{-11}$ | 0.59 | $9.3×10^{-6}$ |
| 1220 | SBF2 | -1.43 | $2.8×10^{-11}$ | -1.52 | $1.0×10^{-5}$ |
| 1221 | GZF1 | 1.60 | $2.9×10^{-11}$ | 1.75 | $1.0×10^{-6}$ |
| 1222 | ASCC1 | -0.76 | $2.9×10^{-11}$ | -0.84 | $7.2×10^{-6}$ |
| 1223 | BUB3 | -0.67 | $3.0×10^{-11}$ | -0.59 | $1.6×10^{-6}$ |
| 1224 | ATAD2B | -1.30 | $3.0×10^{-11}$ | -1.10 | $2.2×10^{-4}$ |
| 1225 | C1ORF56 | 0.87 | $3.0×10^{-11}$ | 0.65 | $4.6×10^{-5}$ |
| 1226 | SNRNP27 | 0.78 | $3.0×10^{-11}$ | 0.85 | $5.7×10^{-7}$ |
| 1227 | WDR5B-DT | 1.18 | $3.0×10^{-11}$ | 1.39 | $1.4×10^{-4}$ |
| 1228 | TMEM177 | 1.20 | $3.0×10^{-11}$ | 0.93 | $1.9×10^{-4}$ |
| 1229 | BMI1 | 0.86 | $3.1×10^{-11}$ | 0.67 | $2.3×10^{-5}$ |
| 1230 | TNFRSF10C | 2.16 | $3.1×10^{-11}$ | 1.67 | $1.2×10^{-5}$ |
| 1231 | ZNF304 | 0.73 | $3.1×10^{-11}$ | 0.93 | $3.2×10^{-7}$ |
| 1232 | ZNF621 | 0.71 | $3.1×10^{-11}$ | 0.54 | $2.2×10^{-5}$ |
| 1233 | LINC02210 | 1.14 | $3.1×10^{-11}$ | 1.02 | $3.3×10^{-7}$ |
| 1234 | PAFAH1B1 | -1.06 | $3.2×10^{-11}$ | -1.25 | $1.1×10^{-5}$ |
| 1235 | ZNF488 | 3.40 | $3.2×10^{-11}$ | 3.29 | $1.5×10^{-4}$ |
| 1236 | MRM1 | 1.06 | $3.2×10^{-11}$ | 1.43 | $9.6×10^{-6}$ |
| 1237 | NPLOC4 | -0.72 | $3.2×10^{-11}$ | -0.61 | $8.5×10^{-6}$ |
| 1238 | ENSG00000287929.1 | 2.56 | $3.3×10^{-11}$ | 2.95 | $3.4×10^{-4}$ |
| 1239 | ADSL | -0.72 | $3.3×10^{-11}$ | -0.83 | $3.7×10^{-6}$ |
| 1240 | RNF10 | -0.60 | $3.3×10^{-11}$ | -0.64 | $1.6×10^{-6}$ |
| 1241 | APLN | 1.77 | $3.4×10^{-11}$ | 1.92 | $2.5×10^{-5}$ |
| 1242 | HINT2 | 0.74 | $3.4×10^{-11}$ | 0.54 | 0.001 |
| 1243 | SYNRG | -0.87 | $3.4×10^{-11}$ | -0.74 | $1.1×10^{-4}$ |
| 1244 | ASAP1 | -1.10 | $3.4×10^{-11}$ | -0.89 | $2.1×10^{-5}$ |
| 1245 | CLDN24 | 2.77 | $3.5×10^{-11}$ | 2.99 | $3.4×10^{-4}$ |
| 1246 | CHAC1 | 3.31 | $3.6×10^{-11}$ | 3.38 | $8.9×10^{-8}$ |
| 1247 | ENSG00000287110.2 | 2.44 | $3.6×10^{-11}$ | 2.24 | $7.4×10^{-4}$ |

| Rank | Gene identifier | Versus all log2FC | Versus all q value | Versus healthy log2FC | Versus healthy q value |
| --- | --- | --- | --- | --- | --- |
| 1248 | G2E3 | -1.25 | $3.6×10^{-11}$ | -1.38 | $2.6×10^{-6}$ |
| 1249 | HYPK | 0.95 | $3.6×10^{-11}$ | 1.06 | $1.0×10^{-6}$ |
| 1250 | NPM3 | 1.41 | $3.7×10^{-11}$ | 1.00 | $9.6×10^{-5}$ |
| 1251 | YDJC | 1.11 | $3.7×10^{-11}$ | 1.29 | $2.8×10^{-6}$ |
| 1252 | ELOA | 0.67 | $3.7×10^{-11}$ | 0.70 | $4.3×10^{-7}$ |
| 1253 | MARK3 | -0.60 | $3.7×10^{-11}$ | -0.50 | $6.9×10^{-6}$ |
| 1254 | ZNF606 | -1.23 | $3.7×10^{-11}$ | -1.18 | $4.2×10^{-5}$ |
| 1255 | MRPS25 | 0.52 | $3.7×10^{-11}$ | 0.47 | $7.6×10^{-5}$ |
| 1256 | KIF2A | -0.78 | $3.8×10^{-11}$ | -0.87 | $1.3×10^{-5}$ |
| 1257 | PSMD3 | 0.69 | $3.8×10^{-11}$ | 0.62 | $9.0×10^{-6}$ |
| 1258 | PDS5B | -1.14 | $3.8×10^{-11}$ | -1.20 | $6.5×10^{-5}$ |
| 1259 | STXBP3 | -0.82 | $3.9×10^{-11}$ | -0.78 | $3.7×10^{-5}$ |
| 1260 | ZNF217 | -1.28 | $3.9×10^{-11}$ | -1.28 | $2.5×10^{-5}$ |
| 1261 | TBX18 | -1.01 | $4.0×10^{-11}$ | -1.11 | $6.2×10^{-5}$ |
| 1262 | PRIM2 | -1.17 | $4.0×10^{-11}$ | -1.23 | $1.8×10^{-6}$ |
| 1263 | H1-2 | 1.21 | $4.1×10^{-11}$ | 1.36 | $4.2×10^{-6}$ |
| 1264 | JMJD1C-AS1 | 1.36 | $4.1×10^{-11}$ | 1.39 | $2.9×10^{-4}$ |
| 1265 | IREB2 | -0.80 | $4.2×10^{-11}$ | -0.74 | $1.9×10^{-4}$ |
| 1266 | ENSG00000251417.2 | 1.91 | $4.2×10^{-11}$ | 2.05 | $9.3×10^{-5}$ |
| 1267 | PRR14L | -0.99 | $4.2×10^{-11}$ | -0.86 | $2.8×10^{-5}$ |
| 1268 | ZBTB9 | 1.21 | $4.2×10^{-11}$ | 1.11 | $3.0×10^{-5}$ |
| 1269 | XPR1 | -0.62 | $4.2×10^{-11}$ | -0.57 | $2.3×10^{-5}$ |
| 1270 | JAGN1 | 0.83 | $4.3×10^{-11}$ | 0.88 | $3.7×10^{-6}$ |
| 1271 | ZNF490 | -1.11 | $4.3×10^{-11}$ | -1.04 | $1.2×10^{-4}$ |
| 1272 | METRNL | -1.22 | $4.3×10^{-11}$ | -0.91 | $9.6×10^{-7}$ |
| 1273 | CAPRIN1 | -0.77 | $4.3×10^{-11}$ | -0.95 | $1.1×10^{-5}$ |
| 1274 | UQCRB | 0.82 | $4.4×10^{-11}$ | 0.72 | $3.2×10^{-6}$ |
| 1275 | MATN1-AS1 | 1.84 | $4.4×10^{-11}$ | 2.05 | $2.2×10^{-6}$ |
| 1276 | SLC35C1 | 0.66 | $4.4×10^{-11}$ | 0.70 | $3.6×10^{-4}$ |
| 1277 | NDUFB2 | 0.63 | $4.5×10^{-11}$ | 0.62 | $5.1×10^{-5}$ |
| 1278 | CLDN22 | 2.66 | $4.6×10^{-11}$ | 3.63 | $3.5×10^{-5}$ |
| 1279 | RASSF9 | 3.10 | $4.6×10^{-11}$ | 2.41 | $2.8×10^{-4}$ |
| 1280 | IGFL3 | 3.47 | $4.6×10^{-11}$ | 4.19 | $6.2×10^{-6}$ |
| 1281 | NMNAT1 | -0.72 | $4.7×10^{-11}$ | -0.88 | $9.0×10^{-6}$ |
| 1282 | MED23 | -0.70 | $4.7×10^{-11}$ | -0.75 | $1.7×10^{-4}$ |
| 1283 | FAM222A | 2.89 | $4.7×10^{-11}$ | 3.63 | $2.1×10^{-4}$ |
| 1284 | VRK3 | -1.08 | $4.7×10^{-11}$ | -0.91 | $8.4×10^{-7}$ |
| 1285 | SRF | 0.76 | $4.8×10^{-11}$ | 0.80 | $2.4×10^{-6}$ |
| 1286 | ABL1 | -1.00 | $4.8×10^{-11}$ | -0.76 | $5.6×10^{-4}$ |
| 1287 | MIR4458HG | 1.19 | $4.9×10^{-11}$ | 1.45 | $1.6×10^{-6}$ |
| 1288 | ENSG00000237310.3 | 2.42 | $4.9×10^{-11}$ | 2.05 | $2.8×10^{-6}$ |
| 1289 | ZNF544 | -1.06 | $4.9×10^{-11}$ | -0.94 | $1.6×10^{-5}$ |
| 1290 | MFN1 | -1.00 | $4.9×10^{-11}$ | -1.07 | $1.6×10^{-5}$ |
| 1291 | MAP4K3 | -1.42 | $4.9×10^{-11}$ | -1.05 | $6.7×10^{-6}$ |
| 1292 | MLLT11 | 1.77 | $4.9×10^{-11}$ | 1.46 | $2.5×10^{-6}$ |
| 1293 | SMARCC1 | -0.97 | $5.0×10^{-11}$ | -1.14 | $1.4×10^{-5}$ |
| 1294 | EML4 | -1.30 | $5.0×10^{-11}$ | -1.06 | $9.1×10^{-6}$ |
| 1295 | BOLA3 | 0.81 | $5.1×10^{-11}$ | 0.80 | $5.1×10^{-4}$ |
| 1296 | SLC35D2 | -1.05 | $5.1×10^{-11}$ | -1.10 | $3.5×10^{-6}$ |
| 1297 | SF3B1 | -0.71 | $5.2×10^{-11}$ | -0.67 | $7.4×10^{-6}$ |

| Rank | Gene identifier | Versus all log2FC | Versus all q value | Versus healthy log2FC | Versus healthy q value |
| --- | --- | --- | --- | --- | --- |
| 1298 | LAMC2 | 1.68 | $5.2×10^{-11}$ | 1.89 | $2.6×10^{-7}$ |
| 1299 | AMACR | 1.37 | $5.2×10^{-11}$ | 0.91 | $4.1×10^{-7}$ |
| 1300 | EHMT1 | -0.98 | $5.2×10^{-11}$ | -1.11 | $2.3×10^{-6}$ |
| 1301 | AKR1B10 | 3.03 | $5.4×10^{-11}$ | 2.04 | $8.6×10^{-5}$ |
| 1302 | SLC6A4 | 3.02 | $5.5×10^{-11}$ | 3.27 | $1.2×10^{-4}$ |
| 1303 | EXOG | 0.63 | $5.6×10^{-11}$ | 0.72 | $7.3×10^{-7}$ |
| 1304 | ENSG00000274340.1 | 3.21 | $5.6×10^{-11}$ | 3.09 | $3.5×10^{-4}$ |
| 1305 | ENSG00000272157.1 | 2.43 | $5.6×10^{-11}$ | 2.59 | $2.5×10^{-4}$ |
| 1306 | IRF2BP1 | 0.90 | $5.6×10^{-11}$ | 0.82 | $2.9×10^{-6}$ |
| 1307 | EIF3M | -0.86 | $5.7×10^{-11}$ | -0.66 | $6.4×10^{-6}$ |
| 1308 | PHF6 | -0.71 | $5.7×10^{-11}$ | -0.87 | $1.1×10^{-5}$ |
| 1309 | SNW1 | -0.96 | $5.8×10^{-11}$ | -0.70 | $3.3×10^{-6}$ |
| 1310 | YJEFN3 | 1.29 | $5.8×10^{-11}$ | 2.03 | $1.0×10^{-4}$ |
| 1311 | NDUFA2 | 0.72 | $5.8×10^{-11}$ | 0.73 | $1.7×10^{-5}$ |
| 1312 | ABHD18 | -0.96 | $5.9×10^{-11}$ | -0.90 | $5.9×10^{-5}$ |
| 1313 | UBR2 | -1.25 | $6.0×10^{-11}$ | -1.05 | $4.3×10^{-5}$ |
| 1314 | ENSG00000260740.2 | 3.33 | $6.0×10^{-11}$ | 3.61 | $1.9×10^{-4}$ |
| 1315 | TXNDC17 | 0.62 | $6.1×10^{-11}$ | 0.67 | $2.2×10^{-4}$ |
| 1316 | TCEAL8 | 0.58 | $6.1×10^{-11}$ | 0.39 | $7.8×10^{-4}$ |
| 1317 | TRIP4 | -1.01 | $6.1×10^{-11}$ | -0.98 | $1.0×10^{-6}$ |
| 1318 | DRG2 | 0.48 | $6.1×10^{-11}$ | 0.42 | $2.9×10^{-4}$ |
| 1319 | STK10 | -0.84 | $6.2×10^{-11}$ | -0.68 | $9.6×10^{-7}$ |
| 1320 | ELP4 | -0.93 | $6.2×10^{-11}$ | -1.17 | $4.6×10^{-6}$ |
| 1321 | ENSG00000224152.2 | 1.18 | $6.2×10^{-11}$ | 1.08 | $2.0×10^{-4}$ |
| 1322 | KDM4A | -1.10 | $6.2×10^{-11}$ | -1.01 | $3.9×10^{-6}$ |
| 1323 | ATE1 | -0.98 | $6.3×10^{-11}$ | -1.11 | $4.2×10^{-5}$ |
| 1324 | MIA | 3.06 | $6.3×10^{-11}$ | 3.03 | 0.002 |
| 1325 | ENSG00000268743.1 | 3.55 | $6.5×10^{-11}$ | 4.76 | $1.6×10^{-7}$ |
| 1326 | BRF2 | 0.88 | $6.5×10^{-11}$ | 0.94 | $1.1×10^{-5}$ |
| 1327 | MAP3K2-DT | 1.53 | $6.5×10^{-11}$ | 1.48 | $7.0×10^{-5}$ |
| 1328 | PARP11 | -0.80 | $6.6×10^{-11}$ | -0.67 | 0.002 |
| 1329 | SATB2 | -0.84 | $6.6×10^{-11}$ | -0.70 | $3.3×10^{-5}$ |
| 1330 | COX6A1 | 0.58 | $6.8×10^{-11}$ | 0.61 | $1.2×10^{-4}$ |
| 1331 | BMERB1 | -1.26 | $6.8×10^{-11}$ | -1.44 | $4.3×10^{-6}$ |
| 1332 | ELAPOR1 | 1.45 | $6.8×10^{-11}$ | 1.30 | $1.8×10^{-4}$ |
| 1333 | TMEM169 | 2.12 | $6.9×10^{-11}$ | 1.68 | $2.8×10^{-5}$ |
| 1334 | UBE2M | 0.74 | $7.0×10^{-11}$ | 0.71 | $6.9×10^{-5}$ |
| 1335 | MED17 | -1.02 | $7.0×10^{-11}$ | -0.74 | $1.1×10^{-4}$ |
| 1336 | TAF7 | 0.75 | $7.0×10^{-11}$ | 0.99 | $2.5×10^{-7}$ |
| 1337 | SSPOP | 3.20 | $7.1×10^{-11}$ | 4.43 | $1.8×10^{-5}$ |
| 1338 | TNFRSF10D | 2.25 | $7.1×10^{-11}$ | 1.66 | $1.9×10^{-6}$ |
| 1339 | EHBP1 | -1.18 | $7.3×10^{-11}$ | -1.34 | $2.9×10^{-5}$ |
| 1340 | N4BP2 | -1.32 | $7.4×10^{-11}$ | -1.23 | $2.4×10^{-4}$ |
| 1341 | ZFHX2-AS1 | 1.70 | $7.4×10^{-11}$ | 1.93 | $4.4×10^{-6}$ |
| 1342 | ARPC5L | 0.83 | $7.4×10^{-11}$ | 1.08 | $3.3×10^{-5}$ |
| 1343 | ENSG00000236255.2 | 1.54 | $7.4×10^{-11}$ | 1.02 | $3.4×10^{-5}$ |
| 1344 | TMEM182 | 1.33 | $7.8×10^{-11}$ | 1.23 | $9.8×10^{-5}$ |
| 1345 | RNF138P1 | 3.41 | $7.9×10^{-11}$ | 3.07 | $3.0×10^{-4}$ |
| 1346 | RGS16 | 2.34 | $8.0×10^{-11}$ | 2.99 | $3.2×10^{-5}$ |
| 1347 | ENSG00000267922.1 | 3.29 | $8.0×10^{-11}$ | 3.63 | $2.0×10^{-5}$ |

| Rank | Gene identifier | Versus all log2FC | Versus all q value | Versus healthy log2FC | Versus healthy q value |
|---|---|---|---|---|---|
| 1348 | CCDC15-DT | 2.10 | $8.0×10^{-11}$ | 1.29 | 0.002 |
| 1349 | TRRAP | -1.01 | $8.1×10^{-11}$ | -1.14 | $9.5×10^{-6}$ |
| 1350 | ATMIN | 0.59 | $8.1×10^{-11}$ | 0.48 | $3.6×10^{-5}$ |
| 1351 | FAM126B | -1.77 | $8.1×10^{-11}$ | -1.41 | $5.7×10^{-5}$ |
| 1352 | EIF6 | 0.79 | $8.2×10^{-11}$ | 0.83 | $7.4×10^{-5}$ |
| 1353 | UPRT | -0.69 | $8.3×10^{-11}$ | -0.74 | $1.6×10^{-5}$ |
| 1354 | ENSG00000270605.1 | 2.03 | $8.3×10^{-11}$ | 2.59 | $3.1×10^{-5}$ |
| 1355 | VAPA | -0.66 | $8.5×10^{-11}$ | -0.64 | $7.0×10^{-6}$ |
| 1356 | KPNB1 | -0.76 | $8.5×10^{-11}$ | -0.70 | $1.1×10^{-5}$ |
| 1357 | LINC00398 | 3.25 | $8.5×10^{-11}$ | 3.07 | $2.1×10^{-4}$ |
| 1358 | RREB1 | -0.84 | $8.5×10^{-11}$ | -0.66 | $1.4×10^{-4}$ |
| 1359 | PSMB4 | 0.64 | $8.6×10^{-11}$ | 0.48 | $2.8×10^{-4}$ |
| 1360 | NEK1 | -1.10 | $8.7×10^{-11}$ | -1.28 | $4.1×10^{-6}$ |
| 1361 | INHBE | 3.42 | $8.9×10^{-11}$ | 3.66 | $6.4×10^{-4}$ |
| 1362 | DHX16 | -0.57 | $9.0×10^{-11}$ | -0.56 | $2.4×10^{-5}$ |
| 1363 | NMNAT2 | 1.91 | $9.0×10^{-11}$ | 1.87 | $1.6×10^{-5}$ |
| 1364 | LINC01869 | 3.27 | $9.1×10^{-11}$ | 2.86 | $5.8×10^{-4}$ |
| 1365 | ADRA2A | 3.55 | $9.2×10^{-11}$ | 2.93 | $2.7×10^{-4}$ |
| 1366 | MEIS1 | -1.35 | $9.2×10^{-11}$ | -1.36 | $1.5×10^{-6}$ |
| 1367 | NCOA3 | -1.24 | $9.3×10^{-11}$ | -1.01 | $1.2×10^{-5}$ |
| 1368 | ENSG00000260285.1 | 1.96 | $9.4×10^{-11}$ | 2.25 | $2.0×10^{-4}$ |
| 1369 | KIN | -1.30 | $9.4×10^{-11}$ | -1.02 | $1.0×10^{-5}$ |
| 1370 | GIGYF2 | -1.12 | $9.5×10^{-11}$ | -0.93 | $1.1×10^{-4}$ |
| 1371 | MSTN | 2.91 | $9.6×10^{-11}$ | 2.91 | $4.1×10^{-5}$ |
| 1372 | AXL | -0.85 | $9.6×10^{-11}$ | -0.66 | $8.2×10^{-8}$ |
| 1373 | ENSG00000273893.1 | 2.03 | $9.7×10^{-11}$ | 2.16 | $8.6×10^{-5}$ |
| 1374 | STX5 | -0.64 | $9.9×10^{-11}$ | -0.51 | $9.3×10^{-6}$ |
| 1375 | NRAV | 1.35 | $9.9×10^{-11}$ | 1.22 | $1.6×10^{-7}$ |
| 1376 | ITGAE | 0.93 | $1.0×10^{-10}$ | 0.64 | $7.4×10^{-5}$ |
| 1377 | PEX16 | 0.61 | $1.0×10^{-10}$ | 0.73 | $3.2×10^{-5}$ |
| 1378 | MKLN1 | -0.94 | $1.0×10^{-10}$ | -0.79 | $1.5×10^{-4}$ |
| 1379 | RABIF | 1.07 | $1.0×10^{-10}$ | 0.91 | $2.1×10^{-6}$ |
| 1380 | LINC02875 | 2.35 | $1.0×10^{-10}$ | 2.21 | $1.2×10^{-5}$ |
| 1381 | GOLPH3 | -0.93 | $1.1×10^{-10}$ | -1.00 | $5.4×10^{-6}$ |
| 1382 | VAC14 | -0.58 | $1.1×10^{-10}$ | -0.58 | $4.3×10^{-6}$ |
| 1383 | HGS | -0.86 | $1.1×10^{-10}$ | -0.66 | $1.4×10^{-7}$ |
| 1384 | GPBP1L1 | -0.66 | $1.1×10^{-10}$ | -0.62 | $7.8×10^{-5}$ |
| 1385 | GMPS | -0.98 | $1.1×10^{-10}$ | -1.11 | $6.8×10^{-6}$ |
| 1386 | PIH1D1 | 0.67 | $1.1×10^{-10}$ | 0.44 | 0.001 |
| 1387 | ZNF48 | 0.81 | $1.1×10^{-10}$ | 0.89 | $5.3×10^{-6}$ |
| 1388 | FRG2C | 3.33 | $1.1×10^{-10}$ | 4.30 | $1.9×10^{-6}$ |
| 1389 | ENSG00000289298.1 | 2.68 | $1.1×10^{-10}$ | 3.15 | 0.003 |
| 1390 | H3C2 | 3.29 | $1.1×10^{-10}$ | 4.16 | $2.5×10^{-5}$ |
| 1391 | PTPRG | -0.83 | $1.1×10^{-10}$ | -0.92 | $6.2×10^{-6}$ |
| 1392 | JCAD | 0.90 | $1.1×10^{-10}$ | 0.80 | $1.5×10^{-6}$ |
| 1393 | PTCD3 | -0.70 | $1.1×10^{-10}$ | -0.71 | $4.4×10^{-5}$ |
| 1394 | SLC39A3 | 0.79 | $1.2×10^{-10}$ | 0.58 | $1.9×10^{-4}$ |
| 1395 | REEP4 | 1.00 | $1.2×10^{-10}$ | 0.88 | $6.4×10^{-5}$ |
| 1396 | HYI | 0.94 | $1.2×10^{-10}$ | 0.64 | $1.1×10^{-5}$ |
| 1397 | ENSG00000271788.1 | 2.53 | $1.2×10^{-10}$ | 2.29 | $4.6×10^{-4}$ |

| Rank | Gene identifier | Versus all log2FC | Versus all q value | Versus healthy log2FC | Versus healthy q value |
|---|---|---|---|---|---|
| 1398 | COX8A | 0.61 | $1.2×10^{-10}$ | 0.66 | $4.6×10^{-5}$ |
| 1399 | HNRNPDL | -1.05 | $1.2×10^{-10}$ | -0.93 | $7.5×10^{-6}$ |
| 1400 | GRPEL2 | 1.79 | $1.2×10^{-10}$ | 1.95 | $4.6×10^{-7}$ |
| 1401 | ADPRH | 1.29 | $1.3×10^{-10}$ | 1.48 | $3.6×10^{-7}$ |
| 1402 | ENSG00000271741.1 | -1.12 | $1.3×10^{-10}$ | -1.16 | $1.1×10^{-4}$ |
| 1403 | CES3 | 3.05 | $1.3×10^{-10}$ | 4.07 | $3.0×10^{-6}$ |
| 1404 | CLK3 | 0.56 | $1.3×10^{-10}$ | 0.73 | $1.7×10^{-6}$ |
| 1405 | ENDOV | 0.75 | $1.3×10^{-10}$ | 0.67 | $1.4×10^{-4}$ |
| 1406 | RSAD1 | 1.32 | $1.3×10^{-10}$ | 0.80 | $5.7×10^{-7}$ |
| 1407 | EIF4E2 | -0.64 | $1.3×10^{-10}$ | -0.64 | $5.9×10^{-6}$ |
| 1408 | NGRN | 0.73 | $1.3×10^{-10}$ | 0.83 | $1.2×10^{-6}$ |
| 1409 | HMGCL | 0.51 | $1.4×10^{-10}$ | 0.49 | $5.1×10^{-5}$ |
| 1410 | PIGV | 0.75 | $1.4×10^{-10}$ | 0.62 | $1.5×10^{-5}$ |
| 1411 | ZNF486 | -1.01 | $1.4×10^{-10}$ | -0.89 | $2.3×10^{-4}$ |
| 1412 | HCG27 | 1.77 | $1.4×10^{-10}$ | 2.65 | $1.0×10^{-4}$ |
| 1413 | DDHD1 | -0.77 | $1.4×10^{-10}$ | -0.79 | $7.2×10^{-5}$ |
| 1414 | RAB18 | -0.76 | $1.4×10^{-10}$ | -0.66 | $3.6×10^{-4}$ |
| 1415 | MRGBP | 0.52 | $1.4×10^{-10}$ | 0.53 | $2.4×10^{-4}$ |
| 1416 | CRNDE | 0.94 | $1.4×10^{-10}$ | 0.82 | $1.4×10^{-7}$ |
| 1417 | G3BP1 | -0.82 | $1.4×10^{-10}$ | -0.65 | $4.6×10^{-5}$ |
| 1418 | PLK2 | 1.67 | $1.4×10^{-10}$ | 2.05 | $5.4×10^{-8}$ |
| 1419 | DDX6 | -0.78 | $1.4×10^{-10}$ | -0.81 | $5.3×10^{-5}$ |
| 1420 | ADGRL2 | -1.10 | $1.4×10^{-10}$ | -1.12 | $1.2×10^{-5}$ |
| 1421 | ENSG00000279619.1 | 2.96 | $1.4×10^{-10}$ | 3.51 | $1.3×10^{-4}$ |
| 1422 | MYL7 | 2.60 | $1.5×10^{-10}$ | 2.32 | 0.002 |
| 1423 | ENSG00000230074.4 | 1.06 | $1.5×10^{-10}$ | 0.73 | $4.3×10^{-5}$ |
| 1424 | TP53I11 | 1.19 | $1.5×10^{-10}$ | 0.92 | $3.2×10^{-6}$ |
| 1425 | RABL2B | 0.56 | $1.5×10^{-10}$ | 0.56 | $2.4×10^{-5}$ |
| 1426 | MAGEE1 | 1.72 | $1.5×10^{-10}$ | 1.26 | $3.1×10^{-6}$ |
| 1427 | GZMM | 3.93 | $1.5×10^{-10}$ | 4.11 | $2.3×10^{-5}$ |
| 1428 | MRGPRE | 2.13 | $1.5×10^{-10}$ | 1.39 | $2.0×10^{-5}$ |
| 1429 | MRPL43 | 0.56 | $1.5×10^{-10}$ | 0.40 | $7.7×10^{-5}$ |
| 1430 | ZC3H11A | -0.89 | $1.5×10^{-10}$ | -0.71 | $9.0×10^{-6}$ |
| 1431 | HNRNPUL1 | -0.57 | $1.5×10^{-10}$ | -0.66 | $2.9×10^{-6}$ |
| 1432 | NUP50-DT | 1.32 | $1.5×10^{-10}$ | 1.65 | $3.3×10^{-7}$ |
| 1433 | EIF5B | -0.56 | $1.5×10^{-10}$ | -0.57 | $7.8×10^{-6}$ |
| 1434 | ENSG00000272106.1 | 1.49 | $1.5×10^{-10}$ | 1.18 | $3.2×10^{-6}$ |
| 1435 | ABCA11P | -1.66 | $1.6×10^{-10}$ | -1.74 | $1.6×10^{-6}$ |
| 1436 | F2RL1 | 2.66 | $1.6×10^{-10}$ | 2.66 | $8.1×10^{-5}$ |
| 1437 | ZMYND8 | -1.06 | $1.6×10^{-10}$ | -0.94 | $4.7×10^{-6}$ |
| 1438 | POLE3 | 0.94 | $1.6×10^{-10}$ | 1.00 | $1.4×10^{-4}$ |
| 1439 | DENND4C | -1.16 | $1.6×10^{-10}$ | -1.23 | $5.1×10^{-5}$ |
| 1440 | SLC46A1 | 1.27 | $1.6×10^{-10}$ | 0.86 | $5.8×10^{-5}$ |
| 1441 | DYNLL2 | 0.68 | $1.6×10^{-10}$ | 0.68 | $4.7×10^{-7}$ |
| 1442 | IMP4 | 0.63 | $1.7×10^{-10}$ | 0.61 | $6.2×10^{-4}$ |
| 1443 | SLC50A1 | 1.20 | $1.7×10^{-10}$ | 0.96 | $6.9×10^{-6}$ |
| 1444 | MRPS15 | 0.64 | $1.7×10^{-10}$ | 0.44 | $4.8×10^{-4}$ |
| 1445 | N4BP2L2 | -1.19 | $1.7×10^{-10}$ | -0.78 | $2.1×10^{-4}$ |
| 1446 | ICE1 | -0.85 | $1.7×10^{-10}$ | -0.90 | $9.0×10^{-6}$ |
| 1447 | SCN3B | 2.63 | $1.7×10^{-10}$ | 3.84 | $4.2×10^{-4}$ |

| Rank | Gene identifier | Versus all log2FC | Versus all q value | Versus healthy log2FC | Versus healthy q value |
| --- | --- | --- | --- | --- | --- |
| 1448 | AHCTF1 | -0.90 | $1.7×10^{-10}$ | -0.79 | $2.3×10^{-4}$ |
| 1449 | POLR3A | -1.05 | $1.7×10^{-10}$ | -0.81 | $2.0×10^{-5}$ |
| 1450 | KATNIP | -0.74 | $1.7×10^{-10}$ | -0.79 | $8.2×10^{-5}$ |
| 1451 | TMEM67 | -0.73 | $1.7×10^{-10}$ | -0.71 | $4.3×10^{-6}$ |
| 1452 | P2RY12 | 3.43 | $1.8×10^{-10}$ | 4.36 | $4.8×10^{-6}$ |
| 1453 | RPL23AP7 | 1.75 | $1.8×10^{-10}$ | 1.11 | $4.3×10^{-6}$ |
| 1454 | LRIG2 | -0.70 | $1.8×10^{-10}$ | -0.63 | $2.0×10^{-4}$ |
| 1455 | SCML1 | 1.22 | $1.8×10^{-10}$ | 1.48 | $4.8×10^{-8}$ |
| 1456 | PHKG2 | 0.53 | $1.8×10^{-10}$ | 0.51 | $2.4×10^{-5}$ |
| 1457 | DHX32 | -0.66 | $1.8×10^{-10}$ | -0.77 | $5.0×10^{-6}$ |
| 1458 | SDHAF1 | 1.09 | $1.8×10^{-10}$ | 0.87 | $6.0×10^{-5}$ |
| 1459 | SUPT3H | -1.24 | $1.8×10^{-10}$ | -1.40 | $4.6×10^{-7}$ |
| 1460 | BRWD3 | -1.55 | $1.8×10^{-10}$ | -1.17 | $3.1×10^{-4}$ |
| 1461 | SLC35E4 | 0.91 | $1.8×10^{-10}$ | 0.65 | $2.8×10^{-4}$ |
| 1462 | IGF1R | -0.95 | $1.8×10^{-10}$ | -0.69 | $6.9×10^{-4}$ |
| 1463 | LRCH3 | -0.95 | $1.8×10^{-10}$ | -1.09 | $2.6×10^{-5}$ |
| 1464 | GCAWKR | 2.48 | $1.8×10^{-10}$ | 2.21 | $4.2×10^{-5}$ |
| 1465 | DYNC1LI1 | -0.87 | $1.8×10^{-10}$ | -0.77 | $1.3×10^{-4}$ |
| 1466 | COQ6 | 0.99 | $1.8×10^{-10}$ | 0.78 | $1.9×10^{-5}$ |
| 1467 | ZNF587 | -0.93 | $1.8×10^{-10}$ | -0.74 | $3.6×10^{-4}$ |
| 1468 | SLTM | -0.97 | $1.9×10^{-10}$ | -0.86 | $9.7×10^{-7}$ |
| 1469 | BTBD3 | 0.80 | $1.9×10^{-10}$ | 0.68 | $3.0×10^{-6}$ |
| 1470 | TADA2A | -0.86 | $1.9×10^{-10}$ | -0.86 | $1.3×10^{-4}$ |
| 1471 | CTNND1 | -0.96 | $1.9×10^{-10}$ | -0.94 | $4.0×10^{-5}$ |
| 1472 | GABARAPL2 | 0.66 | $1.9×10^{-10}$ | 0.68 | $3.1×10^{-6}$ |
| 1473 | PHC3 | -0.95 | $1.9×10^{-10}$ | -0.76 | $2.5×10^{-4}$ |
| 1474 | IPO13 | 0.98 | $1.9×10^{-10}$ | 0.67 | $3.5×10^{-5}$ |
| 1475 | DDA1 | 0.92 | $1.9×10^{-10}$ | 1.10 | $6.9×10^{-6}$ |
| 1476 | NSD3 | -0.68 | $1.9×10^{-10}$ | -0.70 | $3.2×10^{-5}$ |
| 1477 | PCGF1 | 0.91 | $2.0×10^{-10}$ | 0.75 | $3.7×10^{-5}$ |
| 1478 | RAB2A | -0.71 | $2.0×10^{-10}$ | -0.90 | $9.7×10^{-6}$ |
| 1479 | HEBP2 | 0.65 | $2.0×10^{-10}$ | 0.42 | $1.5×10^{-4}$ |
| 1480 | ENSG00000289031.1 | 3.07 | $2.1×10^{-10}$ | 4.63 | $1.6×10^{-8}$ |
| 1481 | MAML2 | -1.67 | $2.2×10^{-10}$ | -1.45 | $7.9×10^{-6}$ |
| 1482 | ENSG00000266208.1 | 1.05 | $2.2×10^{-10}$ | 1.22 | $7.4×10^{-8}$ |
| 1483 | SLC2A2 | 3.46 | $2.2×10^{-10}$ | 3.46 | $1.3×10^{-4}$ |
| 1484 | KRAS | -0.58 | $2.2×10^{-10}$ | -0.65 | $6.6×10^{-5}$ |
| 1485 | CERT1 | -1.09 | $2.2×10^{-10}$ | -1.20 | $3.9×10^{-4}$ |
| 1486 | RAD51B | -1.20 | $2.2×10^{-10}$ | -1.13 | $1.6×10^{-5}$ |
| 1487 | RBM8A | 0.86 | $2.2×10^{-10}$ | 0.98 | $2.7×10^{-7}$ |
| 1488 | AREG | 3.62 | $2.2×10^{-10}$ | 5.46 | $2.5×10^{-6}$ |
| 1489 | LINC02878 | 1.87 | $2.2×10^{-10}$ | 2.42 | $1.5×10^{-5}$ |
| 1490 | TLK2 | -1.36 | $2.2×10^{-10}$ | -0.93 | $2.1×10^{-5}$ |
| 1491 | CDK5R1 | 1.88 | $2.3×10^{-10}$ | 1.97 | $4.7×10^{-4}$ |
| 1492 | GOLGA4 | -0.80 | $2.3×10^{-10}$ | -0.77 | $1.8×10^{-5}$ |
| 1493 | ENSG00000237753.2 | 1.64 | $2.3×10^{-10}$ | 1.34 | $8.3×10^{-5}$ |
| 1494 | STARD7-AS1 | 0.75 | $2.3×10^{-10}$ | 0.64 | $7.0×10^{-4}$ |
| 1495 | BRD1 | -0.73 | $2.3×10^{-10}$ | -0.55 | $7.7×10^{-5}$ |
| 1496 | THOC2 | -0.61 | $2.3×10^{-10}$ | -0.50 | $6.9×10^{-5}$ |
| 1497 | YWHAE | -0.54 | $2.4×10^{-10}$ | -0.62 | $6.6×10^{-6}$ |

| Rank | Gene identifier | Versus all log2FC | Versus all q value | Versus healthy log2FC | Versus healthy q value |
| --- | --- | --- | --- | --- | --- |
| 1498 | ENSG00000272209.1 | 3.28 | $2.4×10^{-10}$ | 3.58 | $1.9×10^{-4}$ |
| 1499 | INTS8 | -0.81 | $2.4×10^{-10}$ | -1.05 | $1.2×10^{-5}$ |
| 1500 | RNF181 | 0.55 | $2.4×10^{-10}$ | 0.61 | $2.7×10^{-5}$ |
| 1501 | SIPA1L1 | -1.24 | $2.5×10^{-10}$ | -1.01 | $2.2×10^{-5}$ |
| 1502 | KAT5 | -0.55 | $2.5×10^{-10}$ | -0.52 | $2.7×10^{-4}$ |
| 1503 | DLX3 | 3.35 | $2.5×10^{-10}$ | 4.10 | $7.0×10^{-5}$ |
| 1504 | EP400 | -0.63 | $2.5×10^{-10}$ | -0.68 | $4.2×10^{-4}$ |
| 1505 | MRPS12 | 0.94 | $2.5×10^{-10}$ | 1.05 | $2.9×10^{-4}$ |
| 1506 | SLC2A11 | 1.36 | $2.6×10^{-10}$ | 0.92 | $5.7×10^{-7}$ |
| 1507 | PHLPP2 | -0.79 | $2.6×10^{-10}$ | -0.63 | $4.9×10^{-4}$ |
| 1508 | LINC00963 | 1.02 | $2.6×10^{-10}$ | 0.80 | $2.6×10^{-6}$ |
| 1509 | TMEM9B-AS1 | 0.88 | $2.7×10^{-10}$ | 1.13 | $6.1×10^{-6}$ |
| 1510 | MRPS26 | 0.93 | $2.7×10^{-10}$ | 0.71 | $2.7×10^{-5}$ |
| 1511 | DPM3 | 0.84 | $2.7×10^{-10}$ | 0.78 | $7.9×10^{-5}$ |
| 1512 | ZNF506 | -0.95 | $2.8×10^{-10}$ | -0.77 | $2.0×10^{-5}$ |
| 1513 | PSPN | 1.27 | $2.8×10^{-10}$ | 1.33 | 0.001 |
| 1514 | GSK3B | -1.12 | $2.8×10^{-10}$ | -1.32 | $6.2×10^{-6}$ |
| 1515 | EFCAB12 | 2.73 | $2.8×10^{-10}$ | 2.57 | $5.1×10^{-5}$ |
| 1516 | YWHAH | 0.83 | $2.8×10^{-10}$ | 0.64 | $9.6×10^{-6}$ |
| 1517 | RAB3GAP1 | -1.13 | $2.8×10^{-10}$ | -0.95 | $2.7×10^{-5}$ |
| 1518 | DNAJB2 | 1.29 | $2.9×10^{-10}$ | 0.85 | $4.6×10^{-7}$ |
| 1519 | IER5 | 1.10 | $2.9×10^{-10}$ | 1.31 | $1.6×10^{-7}$ |
| 1520 | PRRC2A | -0.57 | $2.9×10^{-10}$ | -0.60 | $2.1×10^{-5}$ |
| 1521 | SHPRH | -1.04 | $2.9×10^{-10}$ | -1.12 | $2.7×10^{-4}$ |
| 1522 | ENSG00000286000.1 | 3.05 | $2.9×10^{-10}$ | 3.63 | $6.7×10^{-5}$ |
| 1523 | SNHG20 | 1.06 | $2.9×10^{-10}$ | 1.44 | $7.9×10^{-6}$ |
| 1524 | GLI4 | 1.06 | $3.0×10^{-10}$ | 0.84 | $2.8×10^{-5}$ |
| 1525 | ORC5 | -1.06 | $3.0×10^{-10}$ | -1.16 | $5.5×10^{-6}$ |
| 1526 | TAF1 | -0.98 | $3.0×10^{-10}$ | -1.15 | $1.7×10^{-5}$ |
| 1527 | SRP54 | -0.75 | $3.0×10^{-10}$ | -0.48 | $6.0×10^{-5}$ |
| 1528 | WDR33 | -0.49 | $3.0×10^{-10}$ | -0.53 | $3.0×10^{-6}$ |
| 1529 | GPRACR | 3.09 | $3.0×10^{-10}$ | 2.48 | $2.8×10^{-4}$ |
| 1530 | PGAM5 | 0.71 | $3.0×10^{-10}$ | 0.61 | $3.3×10^{-4}$ |
| 1531 | MAN1A1 | -0.81 | $3.0×10^{-10}$ | -0.85 | $1.7×10^{-5}$ |
| 1532 | LINC01825 | 3.18 | $3.0×10^{-10}$ | 3.70 | $3.6×10^{-5}$ |
| 1533 | PLAA | -0.63 | $3.0×10^{-10}$ | -0.61 | $4.8×10^{-4}$ |
| 1534 | SCAF11 | -0.78 | $3.1×10^{-10}$ | -0.63 | $7.4×10^{-4}$ |
| 1535 | ENSG00000287510.1 | 3.27 | $3.1×10^{-10}$ | 3.48 | $9.5×10^{-5}$ |
| 1536 | MYCBPAP | 2.06 | $3.1×10^{-10}$ | 1.73 | $1.0×10^{-5}$ |
| 1537 | IZUMO1R | 2.73 | $3.1×10^{-10}$ | 3.04 | $9.8×10^{-5}$ |
| 1538 | KRT80 | 3.35 | $3.2×10^{-10}$ | 2.62 | $3.7×10^{-6}$ |
| 1539 | ZNF254 | -1.50 | $3.2×10^{-10}$ | -1.58 | $3.9×10^{-5}$ |
| 1540 | ZNF385C | 3.31 | $3.2×10^{-10}$ | 2.28 | $1.7×10^{-4}$ |
| 1541 | RBBP4 | -0.78 | $3.2×10^{-10}$ | -0.89 | $5.2×10^{-6}$ |
| 1542 | ENSG00000289133.1 | 2.47 | $3.3×10^{-10}$ | 2.36 | $2.6×10^{-5}$ |
| 1543 | TCERG1 | -1.16 | $3.3×10^{-10}$ | -1.04 | $1.2×10^{-6}$ |
| 1544 | NUP153 | -1.14 | $3.3×10^{-10}$ | -0.92 | $2.8×10^{-5}$ |
| 1545 | MAP2K7 | 0.63 | $3.4×10^{-10}$ | 0.75 | $4.3×10^{-6}$ |
| 1546 | DGAT2 | 1.72 | $3.4×10^{-10}$ | 1.78 | $9.3×10^{-5}$ |
| 1547 | DLEU7 | 2.80 | $3.5×10^{-10}$ | 3.45 | $9.3×10^{-5}$ |

| Rank | Gene identifier | Versus all log2FC | Versus all q value | Versus healthy log2FC | Versus healthy q value |
| --- | --- | --- | --- | --- | --- |
| 1548 | ENSG00000251131.2 | 2.02 | $3.5×10^{-10}$ | 2.82 | $2.3×10^{-5}$ |
| 1549 | HOXC13-AS | 3.26 | $3.5×10^{-10}$ | 3.66 | $3.6×10^{-5}$ |
| 1550 | SLC22A5 | 1.10 | $3.6×10^{-10}$ | 1.21 | $2.0×10^{-7}$ |
| 1551 | PPFIBP1 | -0.69 | $3.6×10^{-10}$ | -0.59 | $4.9×10^{-5}$ |
| 1552 | FAM98C | 1.27 | $3.6×10^{-10}$ | 0.76 | $2.8×10^{-5}$ |
| 1553 | FASTKD5 | 0.93 | $3.6×10^{-10}$ | 1.12 | $5.2×10^{-7}$ |
| 1554 | TMEM42 | 1.20 | $3.7×10^{-10}$ | 0.79 | $1.9×10^{-6}$ |
| 1555 | ENSG00000286104.1 | 1.10 | $3.7×10^{-10}$ | 0.98 | 0.002 |
| 1556 | GIHCG | 1.24 | $3.7×10^{-10}$ | 1.06 | $6.8×10^{-5}$ |
| 1557 | VPS4A | 0.56 | $3.7×10^{-10}$ | 0.33 | 0.005 |
| 1558 | POLR2L | 0.70 | $3.7×10^{-10}$ | 0.77 | $5.1×10^{-6}$ |
| 1559 | WRNIP1 | 0.55 | $3.7×10^{-10}$ | 0.43 | $1.7×10^{-5}$ |
| 1560 | PRKAB2 | 0.74 | $3.8×10^{-10}$ | 0.77 | $1.6×10^{-7}$ |
| 1561 | FSCN3 | 3.08 | $3.8×10^{-10}$ | 3.25 | 0.001 |
| 1562 | ZMAT2 | 0.52 | $3.8×10^{-10}$ | 0.66 | $4.3×10^{-6}$ |
| 1563 | UBE3A | -0.78 | $3.9×10^{-10}$ | -0.83 | $1.7×10^{-5}$ |
| 1564 | LTN1 | -0.69 | $3.9×10^{-10}$ | -0.61 | 0.001 |
| 1565 | ENSG00000277895.1 | 2.82 | $4.0×10^{-10}$ | 3.50 | $2.5×10^{-5}$ |
| 1566 | PPIG | -0.56 | $4.0×10^{-10}$ | -0.58 | $3.6×10^{-5}$ |
| 1567 | NEU1 | 0.89 | $4.1×10^{-10}$ | 0.87 | $3.2×10^{-6}$ |
| 1568 | COA5 | 0.86 | $4.2×10^{-10}$ | 0.85 | $1.2×10^{-7}$ |
| 1569 | ENSG00000280063.1 | 1.46 | $4.2×10^{-10}$ | 2.08 | $2.7×10^{-5}$ |
| 1570 | TNKS | -1.02 | $4.2×10^{-10}$ | -1.14 | $4.3×10^{-5}$ |
| 1571 | ARHGEF28 | -0.94 | $4.2×10^{-10}$ | -1.28 | $1.1×10^{-6}$ |
| 1572 | NUP42 | 0.78 | $4.2×10^{-10}$ | 1.03 | $1.0×10^{-6}$ |
| 1573 | ENSG00000235609.7 | -1.99 | $4.3×10^{-10}$ | -1.76 | $1.2×10^{-5}$ |
| 1574 | CDC42EP1 | 1.00 | $4.3×10^{-10}$ | 0.71 | $9.8×10^{-5}$ |
| 1575 | SIGMAR1 | 0.78 | $4.3×10^{-10}$ | 0.48 | $5.3×10^{-5}$ |
| 1576 | SHROOM1 | 1.38 | $4.3×10^{-10}$ | 0.85 | $1.5×10^{-6}$ |
| 1577 | NCK1 | -1.14 | $4.3×10^{-10}$ | -0.97 | $2.5×10^{-5}$ |
| 1578 | XPNPEP3 | -0.98 | $4.4×10^{-10}$ | -1.15 | $6.1×10^{-6}$ |
| 1579 | LSM14A | -0.83 | $4.4×10^{-10}$ | -0.77 | $3.3×10^{-5}$ |
| 1580 | ATP6V0B | 1.18 | $4.4×10^{-10}$ | 1.62 | $2.7×10^{-6}$ |
| 1581 | AMIGO2 | 1.35 | $4.4×10^{-10}$ | 1.87 | $9.9×10^{-6}$ |
| 1582 | ENSG00000214708.4 | 2.46 | $4.4×10^{-10}$ | 3.11 | $3.1×10^{-5}$ |
| 1583 | ATP5F1C | -0.63 | $4.4×10^{-10}$ | -0.76 | $1.4×10^{-6}$ |
| 1584 | METTL18 | 0.67 | $4.5×10^{-10}$ | 0.53 | 0.003 |
| 1585 | DNAJB14 | -0.66 | $4.6×10^{-10}$ | -0.61 | 0.001 |
| 1586 | AAR2 | 0.68 | $4.6×10^{-10}$ | 0.85 | $1.9×10^{-5}$ |
| 1587 | RNF126 | 0.67 | $4.6×10^{-10}$ | 0.78 | $4.2×10^{-5}$ |
| 1588 | ZNF580 | 1.15 | $4.6×10^{-10}$ | 1.13 | $2.5×10^{-7}$ |
| 1589 | SLC30A7 | -1.26 | $4.7×10^{-10}$ | -0.91 | $8.3×10^{-6}$ |
| 1590 | NPAT | -1.60 | $4.7×10^{-10}$ | -1.37 | $2.3×10^{-5}$ |
| 1591 | RBM25 | -1.02 | $4.8×10^{-10}$ | -0.80 | $1.2×10^{-5}$ |
| 1592 | MED1 | -0.74 | $4.8×10^{-10}$ | -0.57 | 0.001 |
| 1593 | ENSG00000204666.3 | 3.07 | $4.8×10^{-10}$ | 2.93 | $5.1×10^{-4}$ |
| 1594 | UBQLN1-AS1 | 1.28 | $4.8×10^{-10}$ | 0.81 | 0.002 |
| 1595 | ENSG00000236741.4 | 2.78 | $4.8×10^{-10}$ | 2.68 | $7.6×10^{-4}$ |
| 1596 | TOMM6 | 0.60 | $4.9×10^{-10}$ | 0.44 | $9.7×10^{-5}$ |
| 1597 | PSPC1 | -0.83 | $4.9×10^{-10}$ | -0.59 | $2.6×10^{-5}$ |

| Rank | Gene identifier | Versus all log2FC | Versus all q value | Versus healthy log2FC | Versus healthy q value |
|---|---|---|---|---|---|
| 1598 | NDUFC2 | 0.70 | $4.9×10^{-10}$ | 0.71 | $2.0×10^{-5}$ |
| 1599 | SS18 | -0.83 | $4.9×10^{-10}$ | -0.62 | $1.4×10^{-4}$ |
| 1600 | PARD3 | -1.47 | $5.0×10^{-10}$ | -1.17 | $8.2×10^{-7}$ |
| 1601 | GPX1 | 0.69 | $5.0×10^{-10}$ | 0.57 | $4.9×10^{-5}$ |
| 1602 | ENSG00000279879.1 | 3.06 | $5.0×10^{-10}$ | 4.53 | $1.1×10^{-5}$ |
| 1603 | UPF3A | 0.70 | $5.1×10^{-10}$ | 0.60 | $8.2×10^{-6}$ |
| 1604 | RELL2 | 0.86 | $5.1×10^{-10}$ | 1.07 | $8.7×10^{-6}$ |
| 1605 | HNRNPU | -0.60 | $5.1×10^{-10}$ | -0.47 | $1.9×10^{-5}$ |
| 1606 | NCOA4P2 | 2.85 | $5.1×10^{-10}$ | 3.20 | $1.7×10^{-4}$ |
| 1607 | GADD45A | 2.81 | $5.1×10^{-10}$ | 3.37 | $1.6×10^{-7}$ |
| 1608 | FAM117A | -1.20 | $5.2×10^{-10}$ | -1.16 | $1.3×10^{-5}$ |
| 1609 | BFAR | -0.71 | $5.4×10^{-10}$ | -0.73 | $5.3×10^{-7}$ |
| 1610 | TPP2 | -0.75 | $5.4×10^{-10}$ | -0.72 | $7.7×10^{-5}$ |
| 1611 | HEY1 | 2.79 | $5.5×10^{-10}$ | 1.69 | $3.4×10^{-5}$ |
| 1612 | CRAMP1 | -0.67 | $5.6×10^{-10}$ | -0.44 | $7.5×10^{-4}$ |
| 1613 | ZFC3H1 | -0.89 | $5.7×10^{-10}$ | -0.75 | 0.002 |
| 1614 | MLYCD | 0.92 | $5.8×10^{-10}$ | 0.88 | $1.8×10^{-5}$ |
| 1615 | SHOC2 | -0.70 | $5.8×10^{-10}$ | -0.67 | $8.4×10^{-5}$ |
| 1616 | ABHD10 | 1.44 | $5.8×10^{-10}$ | 0.72 | $5.8×10^{-6}$ |
| 1617 | TOLLIP-DT | 1.82 | $5.8×10^{-10}$ | 1.66 | $2.9×10^{-5}$ |
| 1618 | MMADHC | -0.50 | $5.9×10^{-10}$ | -0.48 | $5.6×10^{-5}$ |
| 1619 | ENSG00000238142.3 | 1.24 | $5.9×10^{-10}$ | 1.00 | $3.7×10^{-4}$ |
| 1620 | ENSG00000288926.1 | 2.21 | $5.9×10^{-10}$ | 2.20 | $6.5×10^{-4}$ |
| 1621 | ENSG00000279288.1 | 3.31 | $6.0×10^{-10}$ | 2.74 | $3.0×10^{-4}$ |
| 1622 | STK3 | -0.90 | $6.0×10^{-10}$ | -0.82 | $9.6×10^{-5}$ |
| 1623 | C16ORF91 | 1.15 | $6.0×10^{-10}$ | 1.53 | $2.6×10^{-4}$ |
| 1624 | ARID4B | -1.34 | $6.0×10^{-10}$ | -0.93 | $1.4×10^{-5}$ |
| 1625 | ENSG00000288533.1 | 3.28 | $6.0×10^{-10}$ | 2.55 | $1.9×10^{-4}$ |
| 1626 | JMJD4 | -0.80 | $6.1×10^{-10}$ | -0.96 | $3.2×10^{-6}$ |
| 1627 | CLPX | -0.82 | $6.1×10^{-10}$ | -0.90 | $1.0×10^{-5}$ |
| 1628 | TJP1 | -1.29 | $6.2×10^{-10}$ | -0.99 | $1.0×10^{-5}$ |
| 1629 | HOXA1 | 1.28 | $6.2×10^{-10}$ | 1.33 | $5.3×10^{-6}$ |
| 1630 | SPART | -1.22 | $6.2×10^{-10}$ | -0.95 | $2.2×10^{-5}$ |
| 1631 | NRDE2 | -0.79 | $6.3×10^{-10}$ | -0.83 | $6.8×10^{-5}$ |
| 1632 | PSMB7 | -0.77 | $6.3×10^{-10}$ | -0.57 | $8.4×10^{-7}$ |
| 1633 | PAQR9 | 3.15 | $6.5×10^{-10}$ | 3.80 | $4.2×10^{-5}$ |
| 1634 | VPS13D | -1.00 | $6.5×10^{-10}$ | -1.11 | $1.7×10^{-4}$ |
| 1635 | COMMD4 | 0.50 | $6.6×10^{-10}$ | 0.43 | 0.001 |
| 1636 | NOL10 | -0.95 | $6.6×10^{-10}$ | -1.08 | $1.5×10^{-6}$ |
| 1637 | INTS13 | -0.64 | $6.7×10^{-10}$ | -0.88 | $9.3×10^{-6}$ |
| 1638 | SMAD5-AS1 | 2.48 | $6.7×10^{-10}$ | 1.55 | 0.004 |
| 1639 | CDC40 | -0.53 | $6.7×10^{-10}$ | -0.49 | $1.0×10^{-4}$ |
| 1640 | ENSG00000246308.3 | 2.24 | $6.8×10^{-10}$ | 2.39 | $3.3×10^{-4}$ |
| 1641 | TMEM135 | -1.41 | $6.8×10^{-10}$ | -1.27 | $1.2×10^{-5}$ |
| 1642 | NUP107 | -0.66 | $6.9×10^{-10}$ | -0.80 | $2.1×10^{-5}$ |
| 1643 | ZNF596 | 0.93 | $6.9×10^{-10}$ | 0.75 | 0.009 |
| 1644 | ENSG00000170161.7 | 2.06 | $6.9×10^{-10}$ | 1.66 | $1.4×10^{-4}$ |
| 1645 | AGK | -0.79 | $6.9×10^{-10}$ | -0.68 | $3.2×10^{-5}$ |
| 1646 | ENSG00000170846.17 | 1.10 | $7.0×10^{-10}$ | 0.82 | $6.6×10^{-6}$ |
| 1647 | PPP6R2 | -0.54 | $7.0×10^{-10}$ | -0.65 | $5.1×10^{-6}$ |

| Rank | Gene identifier | Versus all log2FC | Versus all q value | Versus healthy log2FC | Versus healthy q value |
| --- | --- | --- | --- | --- | --- |
| 1648 | MRPS9 | -0.62 | $7.0×10^{-10}$ | -0.61 | $4.3×10^{-4}$ |
| 1649 | XPO4 | -0.83 | $7.0×10^{-10}$ | -0.79 | $1.2×10^{-4}$ |
| 1650 | TMEM218 | 1.02 | $7.1×10^{-10}$ | 0.64 | $2.5×10^{-5}$ |
| 1651 | ENSG00000275902.1 | 2.83 | $7.2×10^{-10}$ | 2.45 | $8.8×10^{-4}$ |
| 1652 | SLC35A4 | 0.54 | $7.2×10^{-10}$ | 0.59 | $2.3×10^{-5}$ |
| 1653 | DOCK4 | -1.56 | $7.2×10^{-10}$ | -1.85 | $3.2×10^{-6}$ |
| 1654 | MAD1L1 | -0.75 | $7.3×10^{-10}$ | -0.90 | $1.4×10^{-7}$ |
| 1655 | ENSG00000275441.1 | 2.85 | $7.4×10^{-10}$ | 3.14 | $8.8×10^{-5}$ |
| 1656 | RANBP17 | -1.09 | $7.4×10^{-10}$ | -0.80 | 0.004 |
| 1657 | H2AJ | 0.81 | $7.4×10^{-10}$ | 0.74 | $1.2×10^{-5}$ |
| 1658 | COBL | 3.19 | $7.5×10^{-10}$ | 4.17 | $1.1×10^{-5}$ |
| 1659 | ZFP3 | 0.78 | $7.5×10^{-10}$ | 0.80 | $2.2×10^{-6}$ |
| 1660 | RPL17-C18ORF32 | 0.77 | $7.5×10^{-10}$ | 1.05 | $1.2×10^{-6}$ |
| 1661 | RXYLT1 | 0.74 | $7.7×10^{-10}$ | 0.66 | $3.8×10^{-5}$ |
| 1662 | PPP2R3C | -0.82 | $7.8×10^{-10}$ | -0.70 | $1.6×10^{-5}$ |
| 1663 | CUL5 | -0.58 | $7.8×10^{-10}$ | -0.61 | $9.4×10^{-4}$ |
| 1664 | AMZ2 | 1.21 | $7.8×10^{-10}$ | 0.65 | $9.6×10^{-6}$ |
| 1665 | CATSPERG | 1.33 | $7.8×10^{-10}$ | 2.02 | $2.9×10^{-5}$ |
| 1666 | NDFIP2 | 0.46 | $7.8×10^{-10}$ | 0.35 | 0.001 |
| 1667 | DOC2GP | 2.67 | $7.9×10^{-10}$ | 2.80 | $2.0×10^{-4}$ |
| 1668 | MAPKAPK5 | -0.61 | $7.9×10^{-10}$ | -0.58 | $7.4×10^{-5}$ |
| 1669 | PRSS22 | 3.49 | $7.9×10^{-10}$ | 4.70 | $1.7×10^{-4}$ |
| 1670 | PUM1 | -1.23 | $7.9×10^{-10}$ | -0.91 | $3.6×10^{-5}$ |
| 1671 | ENSG00000269176.2 | 1.54 | $8.0×10^{-10}$ | 1.30 | $5.5×10^{-5}$ |
| 1672 | WAS | 2.76 | $8.0×10^{-10}$ | 3.01 | $2.0×10^{-5}$ |
| 1673 | EXOSC10-AS1 | 1.71 | $8.1×10^{-10}$ | 1.44 | 0.002 |
| 1674 | ZBTB34 | 0.93 | $8.1×10^{-10}$ | 0.84 | $2.5×10^{-5}$ |
| 1675 | NAV3 | -2.29 | $8.1×10^{-10}$ | -1.82 | $2.5×10^{-6}$ |
| 1676 | RIF1 | -0.82 | $8.2×10^{-10}$ | -0.63 | $5.9×10^{-4}$ |
| 1677 | ZNF707 | 0.91 | $8.2×10^{-10}$ | 1.13 | $2.7×10^{-7}$ |
| 1678 | LMNTD2-AS1 | 3.76 | $8.3×10^{-10}$ | 5.42 | $4.8×10^{-7}$ |
| 1679 | PSMA1 | -0.46 | $8.6×10^{-10}$ | -0.41 | $1.9×10^{-5}$ |
| 1680 | TOX4 | -0.87 | $8.7×10^{-10}$ | -0.63 | $2.8×10^{-5}$ |
| 1681 | RFX2 | -0.81 | $8.7×10^{-10}$ | -0.70 | $1.7×10^{-5}$ |
| 1682 | GLRX5 | 0.57 | $8.7×10^{-10}$ | 0.50 | $2.4×10^{-4}$ |
| 1683 | ZFX | -0.81 | $8.7×10^{-10}$ | -0.64 | $6.5×10^{-5}$ |
| 1684 | HEPACAM | 3.42 | $8.8×10^{-10}$ | 4.58 | $4.0×10^{-6}$ |
| 1685 | TRIP11 | -0.57 | $8.8×10^{-10}$ | -0.65 | $3.2×10^{-4}$ |
| 1686 | DHX15 | -0.82 | $8.9×10^{-10}$ | -0.62 | $5.6×10^{-6}$ |
| 1687 | RABGAP1L | -1.27 | $8.9×10^{-10}$ | -1.11 | $2.0×10^{-5}$ |
| 1688 | PDE4DIP | -1.04 | $9.0×10^{-10}$ | -0.79 | $5.1×10^{-6}$ |
| 1689 | FCF1P2 | 4.60 | $9.1×10^{-10}$ | 4.81 | $1.4×10^{-4}$ |
| 1690 | RAB1B | 0.58 | $9.1×10^{-10}$ | 0.47 | $2.2×10^{-5}$ |
| 1691 | SDCBP2 | 1.33 | $9.2×10^{-10}$ | 1.94 | $3.7×10^{-6}$ |
| 1692 | PYM1 | -0.94 | $9.2×10^{-10}$ | -1.04 | $1.1×10^{-6}$ |
| 1693 | ENSG00000226644.5 | 2.73 | $9.4×10^{-10}$ | 2.84 | $1.0×10^{-4}$ |
| 1694 | SAP130 | -1.62 | $9.5×10^{-10}$ | -1.10 | $2.9×10^{-6}$ |
| 1695 | PDXP | 1.91 | $9.5×10^{-10}$ | 1.29 | $2.2×10^{-6}$ |
| 1696 | DMAP1 | 0.85 | $9.5×10^{-10}$ | 0.76 | $3.0×10^{-6}$ |
| 1697 | LBX2 | 0.99 | $9.6×10^{-10}$ | 0.77 | 0.001 |

| Rank | Gene identifier | Versus all log2FC | Versus all q value | Versus healthy log2FC | Versus healthy q value |
| --- | --- | --- | --- | --- | --- |
| 1698 | RXFP2 | 3.96 | $9.6×10^{-10}$ | 4.84 | $4.7×10^{-7}$ |
| 1699 | HABP4 | -0.77 | $9.6×10^{-10}$ | -0.99 | $9.0×10^{-7}$ |
| 1700 | PNLDC1 | 3.30 | $9.6×10^{-10}$ | 3.81 | $1.4×10^{-4}$ |
| 1701 | ENSG00000264112.1 | 1.19 | $9.6×10^{-10}$ | 1.35 | $3.4×10^{-6}$ |
| 1702 | KIAA2026 | -0.65 | $9.7×10^{-10}$ | -0.64 | $7.1×10^{-4}$ |
| 1703 | RTL5 | 1.53 | $9.8×10^{-10}$ | 1.87 | $3.7×10^{-7}$ |
| 1704 | SNX32 | 1.85 | $9.8×10^{-10}$ | 1.87 | $2.5×10^{-4}$ |
| 1705 | KCNF1 | 3.37 | $9.9×10^{-10}$ | 3.20 | $1.1×10^{-4}$ |
| 1706 | DPY19L2P4 | 3.23 | $9.9×10^{-10}$ | 3.73 | $7.5×10^{-5}$ |
| 1707 | NANOGNBP3 | 2.91 | $1.0×10^{-9}$ | 3.26 | $2.9×10^{-5}$ |
| 1708 | ENSG00000285693.1 | 2.70 | $1.0×10^{-9}$ | 4.06 | $5.7×10^{-4}$ |
| 1709 | ZNF708 | -1.41 | $1.0×10^{-9}$ | -1.32 | $7.3×10^{-6}$ |
| 1710 | SESTD1 | -0.96 | $1.1×10^{-9}$ | -0.90 | 0.001 |
| 1711 | RHOV | 2.97 | $1.1×10^{-9}$ | 4.46 | $1.6×10^{-6}$ |
| 1712 | F10-AS1 | 3.27 | $1.1×10^{-9}$ | 2.70 | 0.006 |
| 1713 | DEXI | 0.74 | $1.1×10^{-9}$ | 0.48 | $8.7×10^{-4}$ |
| 1714 | SAFB | -1.10 | $1.1×10^{-9}$ | -0.90 | $1.6×10^{-6}$ |
| 1715 | ZNF429 | -1.14 | $1.1×10^{-9}$ | -1.14 | $2.9×10^{-5}$ |
| 1716 | CLCA2 | 2.57 | $1.1×10^{-9}$ | 1.59 | $7.0×10^{-5}$ |
| 1717 | UGDH | -0.82 | $1.1×10^{-9}$ | -0.77 | $1.8×10^{-6}$ |
| 1718 | ACSL4 | -1.01 | $1.1×10^{-9}$ | -0.72 | $6.9×10^{-4}$ |
| 1719 | EPN3 | 3.80 | $1.1×10^{-9}$ | 3.80 | $1.2×10^{-5}$ |
| 1720 | GLIS3 | -1.26 | $1.1×10^{-9}$ | -0.98 | $3.4×10^{-5}$ |
| 1721 | H2BC8 | 1.88 | $1.2×10^{-9}$ | 2.62 | $2.9×10^{-5}$ |
| 1722 | RBM27 | -1.01 | $1.2×10^{-9}$ | -0.91 | $2.9×10^{-6}$ |
| 1723 | XPO6 | -0.62 | $1.2×10^{-9}$ | -0.52 | $4.5×10^{-6}$ |
| 1724 | RB1 | -0.83 | $1.2×10^{-9}$ | -0.84 | $2.8×10^{-5}$ |
| 1725 | ID2-AS1 | 1.64 | $1.2×10^{-9}$ | 1.11 | $1.2×10^{-5}$ |
| 1726 | RNF187 | 0.66 | $1.2×10^{-9}$ | 0.66 | $3.9×10^{-5}$ |
| 1727 | ENSG00000265752.3 | 2.94 | $1.2×10^{-9}$ | 3.91 | $2.5×10^{-6}$ |
| 1728 | ATP5IF1 | 0.81 | $1.2×10^{-9}$ | 0.71 | $5.5×10^{-6}$ |
| 1729 | TBC1D12 | -1.08 | $1.2×10^{-9}$ | -1.08 | $3.3×10^{-5}$ |
| 1730 | BRCA1 | -1.11 | $1.3×10^{-9}$ | -1.35 | $1.4×10^{-6}$ |
| 1731 | ENSG00000228950.1 | 3.31 | $1.3×10^{-9}$ | 4.05 | $2.6×10^{-6}$ |
| 1732 | FAM209A | 2.98 | $1.3×10^{-9}$ | 3.29 | $5.9×10^{-4}$ |
| 1733 | ADRB2 | 1.91 | $1.3×10^{-9}$ | 2.22 | $4.9×10^{-7}$ |
| 1734 | ENSG00000288778.1 | 3.34 | $1.3×10^{-9}$ | 3.75 | $3.0×10^{-5}$ |
| 1735 | TUBB2A | 0.90 | $1.3×10^{-9}$ | 0.71 | 0.003 |
| 1736 | SFT2D3 | 1.05 | $1.3×10^{-9}$ | 0.64 | $2.0×10^{-4}$ |
| 1737 | C2ORF49-DT | 1.48 | $1.3×10^{-9}$ | 2.47 | $1.0×10^{-4}$ |
| 1738 | ENSG00000261474.1 | 1.57 | $1.4×10^{-9}$ | 1.40 | 0.001 |
| 1739 | TERC | 3.22 | $1.4×10^{-9}$ | 3.00 | $1.4×10^{-4}$ |
| 1740 | ACOX3 | -0.75 | $1.4×10^{-9}$ | -0.84 | $2.2×10^{-5}$ |
| 1741 | CREBBP | -0.90 | $1.4×10^{-9}$ | -0.70 | $4.1×10^{-5}$ |
| 1742 | ENSG00000284874.1 | 2.22 | $1.4×10^{-9}$ | 1.83 | $1.4×10^{-7}$ |
| 1743 | ENSG00000229766.7 | 2.98 | $1.4×10^{-9}$ | 3.44 | $1.3×10^{-5}$ |
| 1744 | BBLN | 0.68 | $1.4×10^{-9}$ | 0.71 | $1.7×10^{-5}$ |
| 1745 | ORC4 | -1.07 | $1.4×10^{-9}$ | -0.75 | $4.4×10^{-4}$ |
| 1746 | WDFY2 | -1.24 | $1.4×10^{-9}$ | -0.95 | $5.2×10^{-6}$ |
| 1747 | ATP6V1B1-AS1 | 2.88 | $1.4×10^{-9}$ | 3.53 | $7.1×10^{-5}$ |

| Rank | Gene identifier | Versus all log2FC | Versus all q value | Versus healthy log2FC | Versus healthy q value |
|---|---|---|---|---|---|
| 1748 | NUDT16 | 0.72 | $1.4×10^{-9}$ | 0.57 | $5.0×10^{-6}$ |
| 1749 | TRMT1L | -1.13 | $1.4×10^{-9}$ | -1.04 | $1.4×10^{-5}$ |
| 1750 | COMMD2 | -0.85 | $1.4×10^{-9}$ | -0.88 | $4.5×10^{-5}$ |
| 1751 | ENSG00000236341.1 | 2.69 | $1.4×10^{-9}$ | 2.96 | $6.0×10^{-4}$ |
| 1752 | MRPL52 | 0.86 | $1.4×10^{-9}$ | 0.96 | $2.6×10^{-5}$ |
| 1753 | C10ORF55 | 1.87 | $1.4×10^{-9}$ | 1.16 | $1.0×10^{-4}$ |
| 1754 | HYAL2 | 0.97 | $1.4×10^{-9}$ | 0.75 | $5.1×10^{-6}$ |
| 1755 | ARFGAP3 | -0.55 | $1.4×10^{-9}$ | -0.63 | $7.0×10^{-5}$ |
| 1756 | CNIH3-AS1 | 2.93 | $1.4×10^{-9}$ | 4.30 | $4.4×10^{-5}$ |
| 1757 | RHOC | 0.47 | $1.4×10^{-9}$ | 0.53 | 0.002 |
| 1758 | RTN4IP1 | -0.99 | $1.4×10^{-9}$ | -1.04 | $5.1×10^{-5}$ |
| 1759 | KAT6A | -0.58 | $1.4×10^{-9}$ | -0.50 | 0.001 |
| 1760 | ERVMER34-1 | 2.83 | $1.4×10^{-9}$ | 3.17 | $1.6×10^{-4}$ |
| 1761 | GPR137 | 0.78 | $1.4×10^{-9}$ | 0.62 | $2.3×10^{-4}$ |
| 1762 | ACTR6 | -0.74 | $1.4×10^{-9}$ | -0.61 | $5.3×10^{-4}$ |
| 1763 | TMEM161A | 0.81 | $1.4×10^{-9}$ | 0.60 | $7.6×10^{-4}$ |
| 1764 | CASP5 | 3.36 | $1.5×10^{-9}$ | 4.19 | $7.2×10^{-7}$ |
| 1765 | IL13 | 3.14 | $1.5×10^{-9}$ | 3.01 | 0.004 |
| 1766 | NAA80 | 1.22 | $1.5×10^{-9}$ | 0.87 | $6.1×10^{-6}$ |
| 1767 | CYHR1 | 0.46 | $1.5×10^{-9}$ | 0.43 | $1.4×10^{-4}$ |
| 1768 | MOB4 | -0.75 | $1.5×10^{-9}$ | -0.63 | $1.4×10^{-4}$ |
| 1769 | EFNA3 | 2.03 | $1.5×10^{-9}$ | 2.41 | $1.8×10^{-4}$ |
| 1770 | ENSG00000287609.1 | 2.62 | $1.5×10^{-9}$ | 2.66 | $3.2×10^{-4}$ |
| 1771 | CLASP1 | -0.93 | $1.5×10^{-9}$ | -0.94 | $9.3×10^{-5}$ |
| 1772 | NR3C1 | -1.64 | $1.5×10^{-9}$ | -1.32 | $2.9×10^{-6}$ |
| 1773 | CCSER2 | -0.66 | $1.6×10^{-9}$ | -0.81 | $2.6×10^{-5}$ |
| 1774 | PDCD10 | -0.75 | $1.6×10^{-9}$ | -0.60 | $3.4×10^{-5}$ |
| 1775 | PLPBP | 0.48 | $1.6×10^{-9}$ | 0.47 | $7.7×10^{-5}$ |
| 1776 | TMEM269 | 2.43 | $1.6×10^{-9}$ | 2.98 | $4.3×10^{-4}$ |
| 1777 | MED13 | -1.32 | $1.6×10^{-9}$ | -0.98 | $1.0×10^{-4}$ |
| 1778 | LINC02104 | 1.56 | $1.6×10^{-9}$ | 1.04 | 0.003 |
| 1779 | AKT3 | -1.15 | $1.6×10^{-9}$ | -1.21 | $1.4×10^{-5}$ |
| 1780 | SRP14-DT | 0.90 | $1.6×10^{-9}$ | 0.84 | $2.8×10^{-4}$ |
| 1781 | STAG1 | -0.92 | $1.6×10^{-9}$ | -1.18 | $4.0×10^{-5}$ |
| 1782 | H2BC15 | 1.98 | $1.6×10^{-9}$ | 2.27 | $8.0×10^{-7}$ |
| 1783 | ZNF497-AS1 | 2.51 | $1.7×10^{-9}$ | 2.42 | $5.2×10^{-4}$ |
| 1784 | TCTE1 | 3.37 | $1.7×10^{-9}$ | 4.35 | $1.3×10^{-5}$ |
| 1785 | CCDC124 | 0.90 | $1.7×10^{-9}$ | 0.50 | $7.3×10^{-4}$ |
| 1786 | GTF3C6 | 0.64 | $1.7×10^{-9}$ | 0.38 | 0.001 |
| 1787 | MAGI3 | -1.03 | $1.7×10^{-9}$ | -1.27 | $1.5×10^{-5}$ |
| 1788 | FBXL7 | -1.54 | $1.7×10^{-9}$ | -1.41 | $8.7×10^{-7}$ |
| 1789 | ZNF24 | 0.77 | $1.7×10^{-9}$ | 1.05 | $8.8×10^{-8}$ |
| 1790 | ROCK2 | -0.98 | $1.7×10^{-9}$ | -1.00 | $3.2×10^{-5}$ |
| 1791 | EMSY | -0.94 | $1.7×10^{-9}$ | -0.64 | 0.002 |
| 1792 | VAV2 | -1.13 | $1.8×10^{-9}$ | -1.11 | $1.4×10^{-6}$ |
| 1793 | ENSG00000266306.1 | 3.28 | $1.8×10^{-9}$ | 2.55 | 0.006 |
| 1794 | CAPN10 | 0.49 | $1.8×10^{-9}$ | 0.63 | $1.6×10^{-5}$ |
| 1795 | CPSF4 | 0.64 | $1.8×10^{-9}$ | 0.68 | $6.9×10^{-6}$ |
| 1796 | ZNF385A | 1.44 | $1.8×10^{-9}$ | 1.65 | $3.9×10^{-8}$ |
| 1797 | REPIN1 | 0.59 | $1.9×10^{-9}$ | 0.64 | $1.1×10^{-5}$ |

| Rank | Gene identifier | Versus all log2FC | Versus all q value | Versus healthy log2FC | Versus healthy q value |
|---|---|---|---|---|---|
| 1798 | CFAP418 | 1.06 | $1.9×10^{-9}$ | 1.04 | $4.5×10^{-6}$ |
| 1799 | ENSG00000256664.1 | -1.21 | $1.9×10^{-9}$ | -0.93 | 0.001 |
| 1800 | B3GALT2 | 3.00 | $1.9×10^{-9}$ | 1.91 | $2.0×10^{-5}$ |
| 1801 | CATIP | 2.96 | $1.9×10^{-9}$ | 3.45 | $4.5×10^{-5}$ |
| 1802 | HBP1 | -1.17 | $1.9×10^{-9}$ | -0.83 | $5.3×10^{-5}$ |
| 1803 | STK38 | -0.78 | $1.9×10^{-9}$ | -0.98 | $4.6×10^{-6}$ |
| 1804 | LCA5L | 1.21 | $1.9×10^{-9}$ | 1.01 | $8.5×10^{-4}$ |
| 1805 | ENSG00000233090.1 | 3.10 | $1.9×10^{-9}$ | 3.77 | $4.5×10^{-6}$ |
| 1806 | SP1 | -0.71 | $2.0×10^{-9}$ | -0.56 | $3.0×10^{-4}$ |
| 1807 | MMP27 | 1.51 | $2.0×10^{-9}$ | 0.75 | $1.6×10^{-4}$ |
| 1808 | ZNF229 | -0.82 | $2.0×10^{-9}$ | -0.75 | 0.001 |
| 1809 | TOR1AIP1 | -0.76 | $2.0×10^{-9}$ | -0.76 | $2.9×10^{-5}$ |
| 1810 | TTC23L-AS1 | 2.09 | $2.0×10^{-9}$ | 1.51 | $1.2×10^{-4}$ |
| 1811 | P4HTM | 1.19 | $2.0×10^{-9}$ | 0.97 | $3.9×10^{-8}$ |
| 1812 | CIB1 | 0.70 | $2.0×10^{-9}$ | 0.50 | 0.002 |
| 1813 | KMT2A | -0.81 | $2.0×10^{-9}$ | -0.76 | 0.001 |
| 1814 | PAM16 | 0.95 | $2.0×10^{-9}$ | 1.18 | $3.7×10^{-5}$ |
| 1815 | FTSJ3 | -0.85 | $2.1×10^{-9}$ | -0.62 | $2.1×10^{-5}$ |
| 1816 | MEIS2 | -1.44 | $2.1×10^{-9}$ | -1.20 | $1.6×10^{-6}$ |
| 1817 | CCT7 | 0.45 | $2.1×10^{-9}$ | 0.36 | 0.001 |
| 1818 | CASK | -0.91 | $2.1×10^{-9}$ | -0.84 | $1.1×10^{-6}$ |
| 1819 | GAA | 0.91 | $2.1×10^{-9}$ | 0.72 | $2.5×10^{-7}$ |
| 1820 | NR0B2 | 2.61 | $2.1×10^{-9}$ | 2.95 | $3.8×10^{-4}$ |
| 1821 | IFRD2 | 0.87 | $2.1×10^{-9}$ | 0.67 | $4.0×10^{-4}$ |
| 1822 | ENSG00000285669.1 | 1.18 | $2.1×10^{-9}$ | 1.18 | $4.7×10^{-4}$ |
| 1823 | TCEA2 | 1.05 | $2.1×10^{-9}$ | 0.88 | $2.5×10^{-5}$ |
| 1824 | CTRC | 3.37 | $2.1×10^{-9}$ | 1.86 | 0.044 |
| 1825 | ZDHHC18 | 0.69 | $2.1×10^{-9}$ | 0.74 | $2.1×10^{-6}$ |
| 1826 | ENSG00000261487.1 | 1.14 | $2.1×10^{-9}$ | 1.06 | $1.0×10^{-4}$ |
| 1827 | MFSD4A | 3.11 | $2.1×10^{-9}$ | 3.08 | $6.2×10^{-5}$ |
| 1828 | PPIAP47 | 3.21 | $2.2×10^{-9}$ | 3.51 | 0.002 |
| 1829 | PLD6 | 1.87 | $2.2×10^{-9}$ | 2.22 | $2.6×10^{-6}$ |
| 1830 | DNAH1 | -1.04 | $2.2×10^{-9}$ | -0.56 | 0.025 |
| 1831 | PFN4 | 2.50 | $2.2×10^{-9}$ | 2.17 | $8.1×10^{-4}$ |
| 1832 | IFT81 | -1.18 | $2.2×10^{-9}$ | -1.39 | $6.5×10^{-6}$ |
| 1833 | C1ORF68 | 2.99 | $2.2×10^{-9}$ | 3.35 | 0.003 |
| 1834 | ENSG00000258559.2 | 1.32 | $2.2×10^{-9}$ | 1.54 | $7.4×10^{-4}$ |
| 1835 | ARID5B | -1.74 | $2.2×10^{-9}$ | -1.04 | $9.8×10^{-5}$ |
| 1836 | DHRS4-AS1 | 0.98 | $2.2×10^{-9}$ | 0.63 | $2.9×10^{-5}$ |
| 1837 | ATG101 | 0.92 | $2.2×10^{-9}$ | 1.06 | $1.4×10^{-4}$ |
| 1838 | HNRNPM | -0.68 | $2.2×10^{-9}$ | -0.57 | $1.1×10^{-6}$ |
| 1839 | PGAM1P8 | 2.01 | $2.3×10^{-9}$ | 1.10 | $2.4×10^{-5}$ |
| 1840 | WASF1 | -0.82 | $2.3×10^{-9}$ | -0.80 | $3.4×10^{-5}$ |
| 1841 | ARMC9 | -1.42 | $2.3×10^{-9}$ | -1.61 | $2.5×10^{-5}$ |
| 1842 | CAMSAP2 | -0.86 | $2.3×10^{-9}$ | -0.79 | $4.7×10^{-5}$ |
| 1843 | ZFP91P1 | 2.80 | $2.4×10^{-9}$ | 2.84 | $6.4×10^{-4}$ |
| 1844 | CNOT6 | -1.24 | $2.4×10^{-9}$ | -0.85 | $5.8×10^{-5}$ |
| 1845 | UBXN4 | -0.50 | $2.4×10^{-9}$ | -0.49 | 0.001 |
| 1846 | BCAR1 | -0.64 | $2.4×10^{-9}$ | -0.59 | $1.0×10^{-6}$ |
| 1847 | HAPLN2 | 3.13 | $2.4×10^{-9}$ | 3.71 | $4.9×10^{-5}$ |

| Rank | Gene identifier | Versus all log2FC | Versus all q value | Versus healthy log2FC | Versus healthy q value |
|---|---|---|---|---|---|
| 1848 | DUSP8 | 2.28 | $2.4×10^{-9}$ | 3.15 | $1.1×10^{-5}$ |
| 1849 | MAP1LC3A | 0.66 | $2.4×10^{-9}$ | 0.64 | $3.1×10^{-5}$ |
| 1850 | CENPV | 1.21 | $2.4×10^{-9}$ | 1.23 | $8.9×10^{-6}$ |
| 1851 | MTFMT | 0.64 | $2.4×10^{-9}$ | 0.55 | $7.4×10^{-6}$ |
| 1852 | ENSG00000242622.3 | 1.50 | $2.4×10^{-9}$ | 1.91 | $1.8×10^{-5}$ |
| 1853 | ENSG00000186019.12 | 1.98 | $2.5×10^{-9}$ | 2.00 | $2.9×10^{-5}$ |
| 1854 | MYO9B | -0.79 | $2.5×10^{-9}$ | -0.70 | $4.5×10^{-6}$ |
| 1855 | MADCAM1 | 1.68 | $2.5×10^{-9}$ | 1.53 | $2.4×10^{-4}$ |
| 1856 | TRAPPC14 | 1.06 | $2.5×10^{-9}$ | 1.49 | $1.2×10^{-7}$ |
| 1857 | LRRC8E | 0.88 | $2.5×10^{-9}$ | 0.79 | $1.0×10^{-5}$ |
| 1858 | QKI | -1.28 | $2.5×10^{-9}$ | -0.99 | $7.3×10^{-6}$ |
| 1859 | CHD6 | -0.99 | $2.5×10^{-9}$ | -0.70 | $3.6×10^{-4}$ |
| 1860 | ENSG00000233178.7 | -1.39 | $2.5×10^{-9}$ | -1.45 | $7.3×10^{-5}$ |
| 1861 | RPL39L | 1.15 | $2.5×10^{-9}$ | 0.68 | 0.003 |
| 1862 | BRAF | -1.14 | $2.6×10^{-9}$ | -1.06 | $2.3×10^{-5}$ |
| 1863 | CDIP1 | 0.79 | $2.6×10^{-9}$ | 0.75 | $3.1×10^{-5}$ |
| 1864 | CES2 | 0.95 | $2.6×10^{-9}$ | 1.13 | $7.0×10^{-8}$ |
| 1865 | ANAPC13 | 0.57 | $2.6×10^{-9}$ | 0.66 | $8.7×10^{-6}$ |
| 1866 | CORO7 | -1.72 | $2.6×10^{-9}$ | -1.28 | $1.2×10^{-5}$ |
| 1867 | SYNE1 | -1.28 | $2.6×10^{-9}$ | -1.11 | $2.2×10^{-5}$ |
| 1868 | SUMO1 | -0.42 | $2.6×10^{-9}$ | -0.32 | $1.7×10^{-4}$ |
| 1869 | FAM234B | 0.99 | $2.6×10^{-9}$ | 1.21 | $5.1×10^{-7}$ |
| 1870 | TMEM129 | 0.87 | $2.6×10^{-9}$ | 0.62 | $4.2×10^{-5}$ |
| 1871 | KANSL1L | -1.55 | $2.7×10^{-9}$ | -1.13 | $6.1×10^{-5}$ |
| 1872 | TEPSIN | 0.70 | $2.7×10^{-9}$ | 0.83 | $9.2×10^{-5}$ |
| 1873 | PPP2R2D | -0.62 | $2.7×10^{-9}$ | -0.74 | $2.7×10^{-5}$ |
| 1874 | CEP57 | -0.84 | $2.7×10^{-9}$ | -0.86 | $6.8×10^{-5}$ |
| 1875 | DEK | -1.18 | $2.7×10^{-9}$ | -0.90 | $5.7×10^{-7}$ |
| 1876 | SPOP | -0.77 | $2.8×10^{-9}$ | -0.64 | $4.7×10^{-6}$ |
| 1877 | UQCRFS1P1 | 0.65 | $2.8×10^{-9}$ | 0.55 | 0.003 |
| 1878 | ENSG00000272829.1 | 2.51 | $2.8×10^{-9}$ | 1.88 | $8.3×10^{-4}$ |
| 1879 | GCC2 | -0.76 | $2.8×10^{-9}$ | -0.52 | $2.4×10^{-4}$ |
| 1880 | BMPER | -1.30 | $2.8×10^{-9}$ | -1.58 | $1.7×10^{-6}$ |
| 1881 | C2CD5 | -1.05 | $2.9×10^{-9}$ | -0.99 | $9.0×10^{-5}$ |
| 1882 | RPL22P2 | 2.20 | $2.9×10^{-9}$ | 2.27 | 0.001 |
| 1883 | EVC2 | -1.62 | $2.9×10^{-9}$ | -1.28 | $1.9×10^{-5}$ |
| 1884 | ENSG00000269729.1 | 1.90 | $2.9×10^{-9}$ | 1.83 | $8.1×10^{-5}$ |
| 1885 | DAB2 | -1.24 | $2.9×10^{-9}$ | -1.23 | $1.4×10^{-4}$ |
| 1886 | TBCEL | -0.85 | $2.9×10^{-9}$ | -0.64 | $2.5×10^{-4}$ |
| 1887 | CCDC24 | 1.29 | $2.9×10^{-9}$ | 0.91 | $2.3×10^{-5}$ |
| 1888 | OAZ3 | 1.30 | $2.9×10^{-9}$ | 0.85 | 0.018 |
| 1889 | POLR1F | 0.87 | $2.9×10^{-9}$ | 1.20 | $6.8×10^{-7}$ |
| 1890 | MISP | 2.56 | $2.9×10^{-9}$ | 3.54 | $1.0×10^{-3}$ |
| 1891 | HEATR3 | -0.96 | $3.0×10^{-9}$ | -1.02 | $3.5×10^{-6}$ |
| 1892 | MNAT1 | -0.99 | $3.0×10^{-9}$ | -0.79 | $2.5×10^{-5}$ |
| 1893 | SEMA3A | -1.35 | $3.0×10^{-9}$ | -1.24 | $3.9×10^{-6}$ |
| 1894 | PHLDA3 | 0.99 | $3.0×10^{-9}$ | 0.70 | $1.2×10^{-5}$ |
| 1895 | DMRTA1 | 3.05 | $3.0×10^{-9}$ | 3.09 | $6.1×10^{-4}$ |
| 1896 | LCE1B | 3.69 | $3.0×10^{-9}$ | 3.74 | 0.006 |
| 1897 | SAV1 | -0.90 | $3.0×10^{-9}$ | -0.91 | $1.5×10^{-6}$ |

| Rank | Gene identifier | Versus all log2FC | Versus all q value | Versus healthy log2FC | Versus healthy q value |
| --- | --- | --- | --- | --- | --- |
| 1898 | ENSG00000288820.1 | 1.39 | $3.0×10^{-9}$ | 1.48 | $6.5×10^{-4}$ |
| 1899 | FTSJ1 | 0.71 | $3.1×10^{-9}$ | 0.49 | 0.001 |
| 1900 | PPP1R3C | 1.74 | $3.1×10^{-9}$ | 1.84 | $1.6×10^{-8}$ |
| 1901 | SUCLG2 | -0.49 | $3.1×10^{-9}$ | -0.52 | $1.7×10^{-5}$ |
| 1902 | PSMB5 | 0.59 | $3.1×10^{-9}$ | 0.39 | 0.001 |
| 1903 | KRT7 | 1.54 | $3.2×10^{-9}$ | 1.68 | $3.6×10^{-5}$ |
| 1904 | DGCR6L | 0.83 | $3.2×10^{-9}$ | 0.47 | $1.8×10^{-4}$ |
| 1905 | LINC01141 | 2.67 | $3.2×10^{-9}$ | 3.14 | $3.2×10^{-5}$ |
| 1906 | ENSG00000187229.3 | 3.73 | $3.2×10^{-9}$ | 5.37 | $2.8×10^{-6}$ |
| 1907 | FAM167B | 1.37 | $3.3×10^{-9}$ | 1.18 | $3.3×10^{-7}$ |
| 1908 | LRRC14 | 0.57 | $3.3×10^{-9}$ | 0.46 | $2.3×10^{-4}$ |
| 1909 | ZNF669 | 0.99 | $3.3×10^{-9}$ | 1.19 | $3.2×10^{-5}$ |
| 1910 | SMAP1 | -0.53 | $3.3×10^{-9}$ | -0.61 | $1.2×10^{-5}$ |
| 1911 | LINC00467 | 1.03 | $3.3×10^{-9}$ | 0.71 | $4.1×10^{-4}$ |
| 1912 | LRRC17 | 1.81 | $3.4×10^{-9}$ | 0.96 | $1.9×10^{-4}$ |
| 1913 | PPP6R3 | -0.57 | $3.4×10^{-9}$ | -0.61 | $2.8×10^{-5}$ |
| 1914 | MINDY3 | -0.58 | $3.4×10^{-9}$ | -0.61 | $5.1×10^{-4}$ |
| 1915 | SCNN1A | 1.42 | $3.4×10^{-9}$ | 2.01 | $4.8×10^{-6}$ |
| 1916 | BICRA | -1.01 | $3.4×10^{-9}$ | -1.04 | $1.3×10^{-5}$ |
| 1917 | CHST14 | 1.23 | $3.4×10^{-9}$ | 0.81 | $4.9×10^{-6}$ |
| 1918 | ENSG00000256028.2 | 1.10 | $3.4×10^{-9}$ | 1.25 | $8.4×10^{-6}$ |
| 1919 | ENSG00000253837.1 | 2.09 | $3.5×10^{-9}$ | 2.28 | $5.6×10^{-5}$ |
| 1920 | MAPK8IP3 | 0.96 | $3.5×10^{-9}$ | 1.09 | $7.5×10^{-8}$ |
| 1921 | UBN1 | -0.67 | $3.6×10^{-9}$ | -0.74 | $2.4×10^{-6}$ |
| 1922 | ITSN2 | -0.81 | $3.6×10^{-9}$ | -0.79 | $7.7×10^{-5}$ |
| 1923 | EI24 | 0.61 | $3.6×10^{-9}$ | 0.34 | $3.6×10^{-4}$ |
| 1924 | NDE1 | -0.76 | $3.7×10^{-9}$ | -0.81 | $4.0×10^{-6}$ |
| 1925 | MRPL27 | 0.72 | $3.7×10^{-9}$ | 0.89 | $1.5×10^{-5}$ |
| 1926 | GON4L | -0.77 | $3.7×10^{-9}$ | -0.56 | 0.001 |
| 1927 | MAML3 | -2.02 | $3.7×10^{-9}$ | -1.95 | $1.1×10^{-6}$ |
| 1928 | ENSG00000206129.4 | 2.84 | $3.7×10^{-9}$ | 2.37 | $4.7×10^{-4}$ |
| 1929 | ZNF239 | 1.33 | $3.7×10^{-9}$ | 1.15 | $3.8×10^{-5}$ |
| 1930 | ENSG00000279806.1 | 3.76 | $3.7×10^{-9}$ | 5.73 | $6.3×10^{-6}$ |
| 1931 | UTP6 | -0.99 | $3.8×10^{-9}$ | -0.72 | $3.2×10^{-5}$ |
| 1932 | SLC25A11 | 0.71 | $3.9×10^{-9}$ | 0.39 | $2.1×10^{-4}$ |
| 1933 | GLI3 | -0.96 | $3.9×10^{-9}$ | -1.17 | $1.8×10^{-6}$ |
| 1934 | ENSG00000280129.1 | 2.72 | $3.9×10^{-9}$ | 4.45 | $1.4×10^{-7}$ |
| 1935 | SMIM26 | 0.66 | $3.9×10^{-9}$ | 0.86 | $1.8×10^{-5}$ |
| 1936 | MEIOC | 2.97 | $3.9×10^{-9}$ | 3.83 | $3.9×10^{-5}$ |
| 1937 | MRPL4 | 0.61 | $3.9×10^{-9}$ | 0.42 | 0.003 |
| 1938 | SPRED3 | 1.11 | $4.0×10^{-9}$ | 1.30 | $3.9×10^{-7}$ |
| 1939 | LATS1 | -0.59 | $4.0×10^{-9}$ | -0.63 | $2.5×10^{-4}$ |
| 1940 | ZNF593 | 1.06 | $4.1×10^{-9}$ | 1.25 | $2.7×10^{-4}$ |
| 1941 | ALDH3A1 | 2.80 | $4.1×10^{-9}$ | 1.40 | $1.3×10^{-4}$ |
| 1942 | SMG1 | -1.12 | $4.2×10^{-9}$ | -0.72 | $3.9×10^{-4}$ |
| 1943 | ATP5MG | 0.49 | $4.2×10^{-9}$ | 0.47 | $3.8×10^{-5}$ |
| 1944 | NXF1 | 0.91 | $4.2×10^{-9}$ | 1.30 | $4.0×10^{-8}$ |
| 1945 | TGFBR3 | -1.41 | $4.2×10^{-9}$ | -1.59 | $2.2×10^{-6}$ |
| 1946 | ENSG00000267317.2 | 0.84 | $4.2×10^{-9}$ | 0.66 | 0.005 |
| 1947 | SNHG6 | 0.58 | $4.2×10^{-9}$ | 0.69 | $1.1×10^{-4}$ |

| Rank | Gene identifier | Versus all log2FC | Versus all q value | Versus healthy log2FC | Versus healthy q value |
|---|---|---|---|---|---|
| 1948 | SLC37A4 | 1.25 | $4.2×10^{-9}$ | 0.88 | $3.1×10^{-6}$ |
| 1949 | MGP | 1.87 | $4.3×10^{-9}$ | 2.01 | $5.3×10^{-5}$ |
| 1950 | RAD21 | -0.49 | $4.3×10^{-9}$ | -0.49 | $2.6×10^{-6}$ |
| 1951 | DTWD1 | -0.79 | $4.3×10^{-9}$ | -0.59 | 0.004 |
| 1952 | ANKRD53 | 1.22 | $4.3×10^{-9}$ | 1.41 | $7.0×10^{-8}$ |
| 1953 | RPLP1 | 0.54 | $4.4×10^{-9}$ | 0.58 | $2.3×10^{-4}$ |
| 1954 | CNOT9 | -0.58 | $4.4×10^{-9}$ | -0.56 | $5.3×10^{-5}$ |
| 1955 | ENSG00000276266.1 | 2.24 | $4.4×10^{-9}$ | 1.94 | 0.011 |
| 1956 | GTF3A | 0.85 | $4.4×10^{-9}$ | 0.40 | 0.002 |
| 1957 | LAGE3 | 1.31 | $4.4×10^{-9}$ | 0.86 | $1.1×10^{-5}$ |
| 1958 | UPK3B | 3.26 | $4.5×10^{-9}$ | 5.00 | $3.6×10^{-8}$ |
| 1959 | MYBPHL | 3.05 | $4.5×10^{-9}$ | 3.12 | $5.1×10^{-4}$ |
| 1960 | ENSG00000253476.1 | 2.21 | $4.5×10^{-9}$ | 2.26 | $7.5×10^{-4}$ |
| 1961 | WASHC2C | -1.11 | $4.6×10^{-9}$ | -0.78 | $5.0×10^{-6}$ |
| 1962 | CBFB | -0.61 | $4.7×10^{-9}$ | -0.56 | $3.4×10^{-5}$ |
| 1963 | TRIML2 | 3.09 | $4.7×10^{-9}$ | 3.31 | $4.1×10^{-5}$ |
| 1964 | GPR18 | 3.24 | $4.8×10^{-9}$ | 3.89 | $5.5×10^{-5}$ |
| 1965 | DSG2 | 1.70 | $4.8×10^{-9}$ | 1.70 | $2.0×10^{-4}$ |
| 1966 | CPT2 | 0.96 | $4.8×10^{-9}$ | 0.83 | $7.5×10^{-7}$ |
| 1967 | UBE2D2 | -0.60 | $4.8×10^{-9}$ | -0.61 | $2.2×10^{-6}$ |
| 1968 | MRPL1 | -0.80 | $4.8×10^{-9}$ | -0.91 | $5.6×10^{-6}$ |
| 1969 | PAPPA-AS2 | 2.81 | $4.8×10^{-9}$ | 2.67 | $8.7×10^{-4}$ |
| 1970 | PIK3R1 | -1.33 | $4.8×10^{-9}$ | -1.42 | $2.5×10^{-6}$ |
| 1971 | LINC00857 | 1.09 | $4.8×10^{-9}$ | 0.68 | $2.3×10^{-4}$ |
| 1972 | SRRM1 | -0.51 | $4.9×10^{-9}$ | -0.42 | $3.3×10^{-4}$ |
| 1973 | FIBIN | 1.94 | $5.0×10^{-9}$ | 1.69 | $3.3×10^{-7}$ |
| 1974 | CUEDC2 | 0.79 | $5.0×10^{-9}$ | 0.59 | $2.5×10^{-5}$ |
| 1975 | KLC1 | -0.61 | $5.0×10^{-9}$ | -0.83 | $3.4×10^{-6}$ |
| 1976 | MRPS24 | 0.65 | $5.1×10^{-9}$ | 0.72 | $3.5×10^{-5}$ |
| 1977 | ENSG00000287978.1 | 2.08 | $5.1×10^{-9}$ | 1.45 | $1.4×10^{-4}$ |
| 1978 | ENSG00000288844.1 | 2.68 | $5.2×10^{-9}$ | 2.54 | 0.001 |
| 1979 | CRYBA1 | 2.24 | $5.2×10^{-9}$ | 1.57 | 0.003 |
| 1980 | EEF1AKMT2 | -0.95 | $5.2×10^{-9}$ | -1.04 | $2.9×10^{-6}$ |
| 1981 | ENSG00000274818.1 | 2.32 | $5.2×10^{-9}$ | 2.54 | $2.6×10^{-4}$ |
| 1982 | ZNF865 | 0.73 | $5.2×10^{-9}$ | 0.41 | 0.003 |
| 1983 | INTS4 | -0.76 | $5.2×10^{-9}$ | -0.84 | $8.5×10^{-6}$ |
| 1984 | SEC31A | -0.64 | $5.2×10^{-9}$ | -0.75 | $6.2×10^{-6}$ |
| 1985 | ZNF468 | 0.99 | $5.3×10^{-9}$ | 1.27 | $2.7×10^{-6}$ |
| 1986 | UBAC2 | -0.58 | $5.3×10^{-9}$ | -0.55 | $4.7×10^{-6}$ |
| 1987 | MMD | 1.05 | $5.4×10^{-9}$ | 1.14 | $7.9×10^{-7}$ |
| 1988 | SPR | 0.80 | $5.4×10^{-9}$ | 0.74 | $6.6×10^{-6}$ |
| 1989 | BMT2 | -1.00 | $5.4×10^{-9}$ | -0.84 | $1.6×10^{-5}$ |
| 1990 | SMPDL3B | 2.87 | $5.5×10^{-9}$ | 2.93 | $1.5×10^{-5}$ |
| 1991 | MED16 | -0.78 | $5.5×10^{-9}$ | -0.98 | $1.2×10^{-7}$ |
| 1992 | ATXN7L2 | 0.78 | $5.5×10^{-9}$ | 0.87 | $2.9×10^{-6}$ |
| 1993 | UCP2 | 1.17 | $5.5×10^{-9}$ | 0.73 | $4.3×10^{-4}$ |
| 1994 | LINC02482 | 1.36 | $5.5×10^{-9}$ | 0.84 | $4.3×10^{-5}$ |
| 1995 | CREG2 | 1.71 | $5.5×10^{-9}$ | 1.63 | $9.1×10^{-4}$ |
| 1996 | ZNF680 | -1.67 | $5.5×10^{-9}$ | -1.47 | $3.0×10^{-5}$ |
| 1997 | AGTR1 | 1.64 | $5.6×10^{-9}$ | 2.28 | $4.1×10^{-7}$ |

| Rank | Gene identifier | Versus all log2FC | Versus all q value | Versus healthy log2FC | Versus healthy q value |
| --- | --- | --- | --- | --- | --- |
| 1998 | NUDT8 | 1.73 | $5.6×10^{-9}$ | 0.85 | $2.5×10^{-4}$ |
| 1999 | ALKBH2 | 1.21 | $5.6×10^{-9}$ | 0.59 | 0.001 |
| 2000 | H2AW | 1.31 | $5.6×10^{-9}$ | 1.54 | $3.1×10^{-7}$ |
| 2001 | NOL6 | 0.90 | $5.6×10^{-9}$ | 1.11 | $2.9×10^{-6}$ |
| 2002 | PBRM1 | -0.87 | $5.6×10^{-9}$ | -1.01 | $3.9×10^{-5}$ |
| 2003 | AGO4 | -1.16 | $5.7×10^{-9}$ | -1.27 | $1.3×10^{-5}$ |
| 2004 | DAPK3 | -0.48 | $5.8×10^{-9}$ | -0.54 | $7.0×10^{-5}$ |
| 2005 | ANKHD1-EIF4EBP3 | -1.27 | $5.8×10^{-9}$ | -1.18 | $5.2×10^{-4}$ |
| 2006 | ENSG00000260914.3 | 0.55 | $5.8×10^{-9}$ | 0.41 | $5.7×10^{-4}$ |
| 2007 | SFXN1 | -0.76 | $5.9×10^{-9}$ | -0.77 | $4.7×10^{-6}$ |
| 2008 | POMT2 | 0.49 | $5.9×10^{-9}$ | 0.39 | $2.9×10^{-4}$ |
| 2009 | WDR24 | 0.74 | $5.9×10^{-9}$ | 0.61 | $4.9×10^{-4}$ |
| 2010 | AVL9 | -0.98 | $6.0×10^{-9}$ | -0.78 | $5.9×10^{-5}$ |
| 2011 | ENSG00000224750.6 | 2.75 | $6.0×10^{-9}$ | 3.21 | $2.8×10^{-4}$ |
| 2012 | RMDN3 | 0.58 | $6.0×10^{-9}$ | 0.55 | $2.5×10^{-5}$ |
| 2013 | ASXL1 | -0.67 | $6.0×10^{-9}$ | -0.59 | $5.5×10^{-4}$ |
| 2014 | HEG1 | -0.87 | $6.1×10^{-9}$ | -0.64 | 0.002 |
| 2015 | FITM2 | 1.73 | $6.2×10^{-9}$ | 1.03 | $1.2×10^{-7}$ |
| 2016 | EXOC1 | -0.47 | $6.2×10^{-9}$ | -0.52 | $1.7×10^{-4}$ |
| 2017 | SLFNL1-AS1 | 2.46 | $6.2×10^{-9}$ | 3.09 | $1.1×10^{-4}$ |
| 2018 | MIR564 | 2.94 | $6.3×10^{-9}$ | 2.61 | 0.017 |
| 2019 | RRP9 | 1.19 | $6.3×10^{-9}$ | 1.47 | $1.1×10^{-5}$ |
| 2020 | PLPPR2 | 1.02 | $6.3×10^{-9}$ | 0.67 | $9.6×10^{-5}$ |
| 2021 | HCCS | 0.95 | $6.3×10^{-9}$ | 1.18 | $8.1×10^{-6}$ |
| 2022 | UBAP1L | 1.10 | $6.3×10^{-9}$ | 1.08 | $2.0×10^{-4}$ |
| 2023 | NUTM2B | 2.84 | $6.3×10^{-9}$ | 3.95 | $6.9×10^{-4}$ |
| 2024 | ZKSCAN8P1 | 1.67 | $6.3×10^{-9}$ | 1.64 | $1.9×10^{-4}$ |
| 2025 | USO1 | -0.66 | $6.3×10^{-9}$ | -0.72 | $1.9×10^{-5}$ |
| 2026 | MBD5 | -1.81 | $6.3×10^{-9}$ | -1.75 | $7.4×10^{-6}$ |
| 2027 | CSTF1 | -0.59 | $6.3×10^{-9}$ | -0.57 | $1.6×10^{-4}$ |
| 2028 | ENO2 | 0.90 | $6.3×10^{-9}$ | 1.00 | $5.7×10^{-7}$ |
| 2029 | RNF169 | -1.01 | $6.4×10^{-9}$ | -0.81 | $3.6×10^{-5}$ |
| 2030 | ZNF22 | 0.73 | $6.4×10^{-9}$ | 0.87 | $1.0×10^{-5}$ |
| 2031 | LINC02020 | 2.85 | $6.4×10^{-9}$ | 2.93 | $3.9×10^{-4}$ |
| 2032 | FUT8-AS1 | 1.62 | $6.6×10^{-9}$ | 1.50 | $7.7×10^{-6}$ |
| 2033 | TANGO6 | -0.92 | $6.6×10^{-9}$ | -1.09 | $1.4×10^{-5}$ |
| 2034 | ZC3H14 | -0.73 | $6.7×10^{-9}$ | -0.79 | $4.4×10^{-5}$ |
| 2035 | ENSG00000249706.1 | 2.28 | $6.7×10^{-9}$ | 1.78 | $3.6×10^{-4}$ |
| 2036 | CHIC1 | -0.81 | $6.8×10^{-9}$ | -0.95 | $1.7×10^{-4}$ |
| 2037 | STXBP4 | -0.94 | $6.8×10^{-9}$ | -0.91 | $2.7×10^{-4}$ |
| 2038 | ITPR2 | -1.06 | $6.8×10^{-9}$ | -0.94 | $1.5×10^{-5}$ |
| 2039 | REST | -0.70 | $6.8×10^{-9}$ | -0.61 | $8.1×10^{-5}$ |
| 2040 | ZNF516-AS1 | 1.40 | $6.8×10^{-9}$ | 1.14 | 0.006 |
| 2041 | MEX3A | 1.89 | $6.9×10^{-9}$ | 1.81 | $1.3×10^{-6}$ |
| 2042 | TMTC2 | -1.27 | $7.0×10^{-9}$ | -1.21 | $2.3×10^{-4}$ |
| 2043 | AKAP10 | -0.66 | $7.0×10^{-9}$ | -0.58 | $4.0×10^{-4}$ |
| 2044 | NPEPPS | -0.72 | $7.1×10^{-9}$ | -0.73 | $7.1×10^{-5}$ |
| 2045 | ENSG00000286886.1 | 3.03 | $7.2×10^{-9}$ | 2.96 | $4.4×10^{-4}$ |
| 2046 | MAU2 | -0.83 | $7.2×10^{-9}$ | -0.56 | $6.9×10^{-6}$ |
| 2047 | CUL2 | -0.83 | $7.3×10^{-9}$ | -0.80 | $2.0×10^{-5}$ |

| Rank | Gene identifier | Versus all log2FC | Versus all q value | Versus healthy log2FC | Versus healthy q value |
| --- | --- | --- | --- | --- | --- |
| 2048 | HAX1 | 0.67 | $7.3×10^{-9}$ | 0.76 | $1.7×10^{-5}$ |
| 2049 | SLK | -0.86 | $7.3×10^{-9}$ | -0.79 | $1.4×10^{-5}$ |
| 2050 | SNHG21 | 1.04 | $7.3×10^{-9}$ | 0.76 | 0.004 |
| 2051 | C1ORF50 | 0.78 | $7.5×10^{-9}$ | 0.47 | $1.3×10^{-4}$ |
| 2052 | TCAP | 2.59 | $7.5×10^{-9}$ | 3.43 | $6.0×10^{-4}$ |
| 2053 | PSMB1 | -0.62 | $7.6×10^{-9}$ | -0.59 | $4.4×10^{-6}$ |
| 2054 | NAA15 | -0.87 | $7.6×10^{-9}$ | -0.71 | $4.9×10^{-5}$ |
| 2055 | LIMD1 | -0.72 | $7.7×10^{-9}$ | -0.70 | $4.2×10^{-6}$ |
| 2056 | DPEP2NB | 3.02 | $7.7×10^{-9}$ | 3.18 | 0.012 |
| 2057 | PHLDB3 | 0.71 | $7.8×10^{-9}$ | 0.62 | $6.7×10^{-5}$ |
| 2058 | NAXE | 0.75 | $7.8×10^{-9}$ | 0.40 | $2.4×10^{-4}$ |
| 2059 | RPP40 | 0.97 | $7.8×10^{-9}$ | 0.79 | $1.8×10^{-5}$ |
| 2060 | EYA3 | -0.50 | $7.9×10^{-9}$ | -0.47 | $3.0×10^{-4}$ |
| 2061 | ENSG00000270638.1 | 2.85 | $7.9×10^{-9}$ | 2.79 | $3.6×10^{-4}$ |
| 2062 | H3C1 | 3.05 | $7.9×10^{-9}$ | 4.18 | $2.8×10^{-6}$ |
| 2063 | GNA15 | 3.22 | $8.0×10^{-9}$ | 3.95 | $1.8×10^{-5}$ |
| 2064 | FBXL19 | -0.90 | $8.0×10^{-9}$ | -0.93 | $2.0×10^{-6}$ |
| 2065 | NDUFA13 | 0.70 | $8.1×10^{-9}$ | 0.58 | $1.4×10^{-4}$ |
| 2066 | SPIN3 | 0.62 | $8.1×10^{-9}$ | 0.54 | $4.1×10^{-4}$ |
| 2067 | ENSG00000267069.2 | 2.92 | $8.1×10^{-9}$ | 2.92 | $7.6×10^{-4}$ |
| 2068 | SLC30A9 | -0.62 | $8.1×10^{-9}$ | -0.81 | $3.2×10^{-6}$ |
| 2069 | SEC24C | -0.52 | $8.1×10^{-9}$ | -0.47 | $2.8×10^{-5}$ |
| 2070 | BPGM | 0.94 | $8.1×10^{-9}$ | 1.06 | $2.8×10^{-6}$ |
| 2071 | ASH1L | -0.98 | $8.2×10^{-9}$ | -1.06 | $1.3×10^{-4}$ |
| 2072 | KLF5 | 1.58 | $8.3×10^{-9}$ | 1.57 | $1.9×10^{-5}$ |
| 2073 | ENSG00000266311.6 | 2.52 | $8.3×10^{-9}$ | 2.31 | 0.002 |
| 2074 | NAP1L3 | 2.76 | $8.3×10^{-9}$ | 1.41 | $6.2×10^{-5}$ |
| 2075 | PTRHD1 | 0.71 | $8.4×10^{-9}$ | 0.59 | $1.9×10^{-4}$ |
| 2076 | RSRC1 | -1.27 | $8.4×10^{-9}$ | -1.27 | $8.8×10^{-6}$ |
| 2077 | NLRP1 | -0.76 | $8.4×10^{-9}$ | -0.90 | $9.1×10^{-6}$ |
| 2078 | MIRLET7BHG | -1.23 | $8.5×10^{-9}$ | -0.98 | $5.7×10^{-5}$ |
| 2079 | PTBP3 | -0.87 | $8.6×10^{-9}$ | -0.73 | $3.1×10^{-5}$ |
| 2080 | CNNM4 | 1.07 | $8.6×10^{-9}$ | 0.73 | $6.9×10^{-5}$ |
| 2081 | TSPYL5 | 0.63 | $8.6×10^{-9}$ | 0.61 | $2.9×10^{-6}$ |
| 2082 | FOXD2 | 1.94 | $8.6×10^{-9}$ | 1.77 | $2.7×10^{-5}$ |
| 2083 | ENSG00000273141.1 | 2.83 | $8.7×10^{-9}$ | 3.57 | $1.5×10^{-5}$ |
| 2084 | POLR2C | 0.63 | $8.7×10^{-9}$ | 0.50 | $3.4×10^{-4}$ |
| 2085 | NEAT1 | -1.41 | $8.7×10^{-9}$ | -0.72 | 0.019 |
| 2086 | RESF1 | -1.01 | $8.8×10^{-9}$ | -0.78 | 0.001 |
| 2087 | ENKD1 | 0.99 | $8.9×10^{-9}$ | 0.69 | $2.3×10^{-4}$ |
| 2088 | TMEM147-AS1 | 0.88 | $8.9×10^{-9}$ | 1.25 | $2.0×10^{-6}$ |
| 2089 | AGT | 1.23 | $8.9×10^{-9}$ | 1.00 | $8.2×10^{-6}$ |
| 2090 | GALR2 | 2.79 | $8.9×10^{-9}$ | 4.71 | $5.1×10^{-6}$ |
| 2091 | PPP4R3B | -0.76 | $9.0×10^{-9}$ | -0.75 | $2.9×10^{-5}$ |
| 2092 | FAM220A | 1.09 | $9.1×10^{-9}$ | 0.63 | $1.3×10^{-4}$ |
| 2093 | TTPAL | 0.52 | $9.2×10^{-9}$ | 0.36 | $4.2×10^{-4}$ |
| 2094 | ENSG00000268896.1 | 2.88 | $9.3×10^{-9}$ | 3.54 | $1.1×10^{-5}$ |
| 2095 | PKD1 | -0.78 | $9.3×10^{-9}$ | -0.68 | $2.8×10^{-6}$ |
| 2096 | UPF2 | -0.76 | $9.3×10^{-9}$ | -0.54 | $3.7×10^{-5}$ |
| 2097 | RGMB | -1.21 | $9.4×10^{-9}$ | -1.46 | $1.3×10^{-5}$ |

| Rank | Gene identifier | Versus all log2FC | Versus all q value | Versus healthy log2FC | Versus healthy q value |
|---|---|---|---|---|---|
| 2098 | SNHG18 | 1.08 | $9.5×10^{-9}$ | 0.67 | $9.6×10^{-6}$ |
| 2099 | ENSG00000272986.1 | 2.40 | $9.5×10^{-9}$ | 2.73 | $7.1×10^{-4}$ |
| 2100 | NBEAL1 | -0.88 | $9.6×10^{-9}$ | -1.05 | $1.7×10^{-4}$ |
| 2101 | KMT2C | -1.17 | $9.6×10^{-9}$ | -1.14 | $6.3×10^{-5}$ |
| 2102 | TOR1A | 0.70 | $9.6×10^{-9}$ | 0.86 | $1.9×10^{-6}$ |
| 2103 | STYXL1 | -0.69 | $9.6×10^{-9}$ | -0.58 | $4.0×10^{-5}$ |
| 2104 | DBT | -0.55 | $9.7×10^{-9}$ | -0.42 | 0.003 |
| 2105 | RPS29P16 | 3.01 | $9.8×10^{-9}$ | 2.98 | $2.2×10^{-4}$ |
| 2106 | MED18 | 0.62 | $9.8×10^{-9}$ | 0.66 | $2.0×10^{-4}$ |
| 2107 | PLEKHM1 | -0.77 | $9.8×10^{-9}$ | -0.92 | $5.7×10^{-5}$ |
| 2108 | SLC25A25-AS1 | 1.50 | $9.9×10^{-9}$ | 2.49 | $1.8×10^{-5}$ |
| 2109 | NT5C2 | -0.86 | $1.0×10^{-8}$ | -0.62 | $6.8×10^{-5}$ |
| 2110 | ENSG00000240731.1 | 1.53 | $1.0×10^{-8}$ | 1.70 | $3.0×10^{-4}$ |
| 2111 | JPT1 | 0.74 | $1.0×10^{-8}$ | 0.49 | $2.6×10^{-4}$ |
| 2112 | NPRL2 | 1.02 | $1.0×10^{-8}$ | 0.66 | $7.2×10^{-5}$ |
| 2113 | PMVK | 1.32 | $1.0×10^{-8}$ | 0.75 | $6.6×10^{-5}$ |
| 2114 | ATP2A1 | 1.67 | $1.0×10^{-8}$ | 2.30 | 0.003 |
| 2115 | MSTO1 | 0.83 | $1.1×10^{-8}$ | 0.59 | $5.3×10^{-4}$ |
| 2116 | USP33 | -1.25 | $1.1×10^{-8}$ | -0.99 | $2.4×10^{-5}$ |
| 2117 | GABPB1-AS1 | 1.13 | $1.1×10^{-8}$ | 1.79 | $2.0×10^{-8}$ |
| 2118 | PRMT5 | 0.90 | $1.1×10^{-8}$ | 1.21 | $7.2×10^{-6}$ |
| 2119 | ENSG00000286028.1 | 3.09 | $1.1×10^{-8}$ | 3.91 | $6.0×10^{-6}$ |
| 2120 | MAP3K5 | -1.51 | $1.1×10^{-8}$ | -1.08 | $9.2×10^{-6}$ |
| 2121 | ZNF771 | 1.30 | $1.1×10^{-8}$ | 0.64 | $9.8×10^{-4}$ |
| 2122 | EEF2KMT | 0.99 | $1.1×10^{-8}$ | 0.88 | $3.1×10^{-5}$ |
| 2123 | TJAP1 | 0.67 | $1.1×10^{-8}$ | 0.86 | $6.1×10^{-6}$ |
| 2124 | COQ3 | 0.79 | $1.1×10^{-8}$ | 0.55 | $2.6×10^{-4}$ |
| 2125 | ENSG00000205444.4 | 2.60 | $1.1×10^{-8}$ | 2.58 | $5.0×10^{-5}$ |
| 2126 | DBN1 | -0.70 | $1.1×10^{-8}$ | -0.76 | $7.2×10^{-7}$ |
| 2127 | ALDOC | 1.74 | $1.2×10^{-8}$ | 1.12 | $1.5×10^{-5}$ |
| 2128 | PABPN1 | 0.50 | $1.2×10^{-8}$ | 0.55 | $4.7×10^{-7}$ |
| 2129 | ENSG00000260464.1 | 2.36 | $1.2×10^{-8}$ | 3.42 | $1.7×10^{-5}$ |
| 2130 | MED13L | -1.42 | $1.2×10^{-8}$ | -1.06 | $2.1×10^{-5}$ |
| 2131 | SETMAR | 1.18 | $1.2×10^{-8}$ | 0.61 | $8.5×10^{-4}$ |
| 2132 | PPP1CC | -0.63 | $1.2×10^{-8}$ | -0.83 | $2.8×10^{-6}$ |
| 2133 | PPP1R14C | 2.28 | $1.2×10^{-8}$ | 2.07 | 0.001 |
| 2134 | HERC4 | -1.53 | $1.2×10^{-8}$ | -0.96 | $1.8×10^{-4}$ |
| 2135 | ZNF319 | 0.59 | $1.2×10^{-8}$ | 0.54 | $2.7×10^{-4}$ |
| 2136 | ENSG00000289339.1 | 1.63 | $1.2×10^{-8}$ | 1.87 | $3.5×10^{-5}$ |
| 2137 | ATM | -0.96 | $1.2×10^{-8}$ | -1.08 | $1.5×10^{-4}$ |
| 2138 | LINC02541 | 3.52 | $1.2×10^{-8}$ | 3.92 | $1.9×10^{-5}$ |
| 2139 | COX18 | 0.95 | $1.2×10^{-8}$ | 0.58 | $5.3×10^{-5}$ |
| 2140 | ZNF197 | -0.92 | $1.2×10^{-8}$ | -0.81 | $1.5×10^{-4}$ |
| 2141 | ANAPC1 | -0.67 | $1.2×10^{-8}$ | -0.84 | $3.5×10^{-5}$ |
| 2142 | ZMYM6 | -0.69 | $1.2×10^{-8}$ | -0.84 | $5.2×10^{-5}$ |
| 2143 | VPS13B | -1.16 | $1.2×10^{-8}$ | -1.48 | $9.0×10^{-5}$ |
| 2144 | LSM5 | 0.66 | $1.2×10^{-8}$ | 0.46 | $3.9×10^{-4}$ |
| 2145 | NT5DC3 | 0.57 | $1.2×10^{-8}$ | 0.57 | $1.9×10^{-5}$ |
| 2146 | SERF1A | 0.88 | $1.3×10^{-8}$ | 0.55 | 0.003 |
| 2147 | STIL | -1.10 | $1.3×10^{-8}$ | -1.21 | $2.9×10^{-5}$ |

| Rank | Gene identifier | Versus all log2FC | Versus all q value | Versus healthy log2FC | Versus healthy q value |
| --- | --- | --- | --- | --- | --- |
| 2148 | CCNG2 | -0.62 | $1.3×10^{-8}$ | -0.61 | $9.8×10^{-5}$ |
| 2149 | CCBE1 | -1.00 | $1.3×10^{-8}$ | -1.21 | $1.1×10^{-6}$ |
| 2150 | ROBO1 | -1.01 | $1.3×10^{-8}$ | -1.13 | $3.2×10^{-5}$ |
| 2151 | RNF111 | -0.73 | $1.3×10^{-8}$ | -0.47 | 0.002 |
| 2152 | TDRKH-AS1 | 2.02 | $1.3×10^{-8}$ | 2.49 | $7.5×10^{-4}$ |
| 2153 | CHRNA9 | 3.27 | $1.3×10^{-8}$ | 3.94 | $1.5×10^{-5}$ |
| 2154 | VAMP1 | 0.82 | $1.3×10^{-8}$ | 0.91 | $9.9×10^{-7}$ |
| 2155 | ZEB2 | -1.20 | $1.3×10^{-8}$ | -0.90 | $4.2×10^{-6}$ |
| 2156 | PAPOLG | -0.90 | $1.3×10^{-8}$ | -0.58 | 0.002 |
| 2157 | DNAI4 | -0.80 | $1.3×10^{-8}$ | -0.64 | $7.7×10^{-4}$ |
| 2158 | ENSG00000231856.3 | 1.88 | $1.3×10^{-8}$ | 2.37 | $4.2×10^{-5}$ |
| 2159 | R3HDM4 | -0.77 | $1.3×10^{-8}$ | -0.71 | $3.6×10^{-7}$ |
| 2160 | ZNF263 | 0.67 | $1.3×10^{-8}$ | 0.78 | $2.7×10^{-5}$ |
| 2161 | PDP2 | 0.89 | $1.3×10^{-8}$ | 0.94 | $9.4×10^{-7}$ |
| 2162 | PLIN4 | 2.09 | $1.3×10^{-8}$ | 1.60 | $3.5×10^{-5}$ |
| 2163 | ZNF532 | -0.66 | $1.3×10^{-8}$ | -0.50 | 0.004 |
| 2164 | VPS13A | -0.77 | $1.3×10^{-8}$ | -0.80 | 0.001 |
| 2165 | TRPV3 | 1.45 | $1.3×10^{-8}$ | 1.63 | $4.9×10^{-6}$ |
| 2166 | EDC3 | -0.39 | $1.3×10^{-8}$ | -0.41 | $2.5×10^{-4}$ |
| 2167 | DHTKD1 | -1.34 | $1.3×10^{-8}$ | -1.20 | $6.9×10^{-6}$ |
| 2168 | LBHD1 | 0.84 | $1.4×10^{-8}$ | 0.71 | 0.001 |
| 2169 | ARF6 | -0.62 | $1.4×10^{-8}$ | -0.58 | $1.7×10^{-5}$ |
| 2170 | DNAJC7 | -0.77 | $1.4×10^{-8}$ | -0.54 | $7.0×10^{-6}$ |
| 2171 | ZRANB3 | -0.88 | $1.4×10^{-8}$ | -1.03 | $5.7×10^{-5}$ |
| 2172 | COPS2 | -0.64 | $1.4×10^{-8}$ | -0.56 | $1.3×10^{-4}$ |
| 2173 | UBALD2 | 0.88 | $1.4×10^{-8}$ | 1.13 | $4.6×10^{-5}$ |
| 2174 | VPS13B-DT | 1.05 | $1.4×10^{-8}$ | 1.30 | $5.7×10^{-5}$ |
| 2175 | SURF2 | 0.74 | $1.4×10^{-8}$ | 0.63 | 0.002 |
| 2176 | GEMIN2 | -0.89 | $1.4×10^{-8}$ | -0.82 | $1.4×10^{-4}$ |
| 2177 | SLC6A17 | 1.69 | $1.4×10^{-8}$ | 1.69 | $2.6×10^{-4}$ |
| 2178 | ENSG00000251257.2 | 2.47 | $1.4×10^{-8}$ | 3.52 | $3.2×10^{-6}$ |
| 2179 | HDAC8 | -0.55 | $1.4×10^{-8}$ | -0.70 | $5.1×10^{-5}$ |
| 2180 | INPP5B | -0.80 | $1.4×10^{-8}$ | -1.08 | $7.4×10^{-7}$ |
| 2181 | SUDS3 | -0.72 | $1.4×10^{-8}$ | -0.54 | 0.002 |
| 2182 | METAP1 | -0.57 | $1.4×10^{-8}$ | -0.73 | $5.3×10^{-6}$ |
| 2183 | DDX19B | -0.62 | $1.4×10^{-8}$ | -0.77 | $2.0×10^{-6}$ |
| 2184 | ENSG00000260743.1 | 1.37 | $1.5×10^{-8}$ | 1.21 | 0.003 |
| 2185 | FOXL2 | 1.08 | $1.5×10^{-8}$ | 0.65 | $3.1×10^{-5}$ |
| 2186 | NUAK1 | 1.07 | $1.5×10^{-8}$ | 0.68 | $5.3×10^{-6}$ |
| 2187 | SLC17A7 | 1.19 | $1.5×10^{-8}$ | 0.79 | 0.004 |
| 2188 | FAF1 | -1.03 | $1.5×10^{-8}$ | -1.27 | $3.0×10^{-6}$ |
| 2189 | IRGQ | 0.89 | $1.5×10^{-8}$ | 1.24 | $5.9×10^{-7}$ |
| 2190 | NCOA6 | -0.86 | $1.5×10^{-8}$ | -0.99 | $2.8×10^{-5}$ |
| 2191 | PJVK | 1.26 | $1.5×10^{-8}$ | 1.64 | $3.6×10^{-5}$ |
| 2192 | KAT7 | -0.65 | $1.5×10^{-8}$ | -0.68 | $2.6×10^{-5}$ |
| 2193 | AP3M2 | 0.79 | $1.5×10^{-8}$ | 0.61 | $5.8×10^{-6}$ |
| 2194 | NUDT11 | 0.98 | $1.5×10^{-8}$ | 1.04 | $4.7×10^{-7}$ |
| 2195 | NOC2L | 0.50 | $1.5×10^{-8}$ | 0.52 | 0.002 |
| 2196 | CHPF | 0.74 | $1.5×10^{-8}$ | 0.54 | $6.6×10^{-4}$ |
| 2197 | TIMM8A | 1.16 | $1.5×10^{-8}$ | 1.14 | $1.6×10^{-5}$ |

| Rank | Gene identifier | Versus all log2FC | Versus all q value | Versus healthy log2FC | Versus healthy q value |
| --- | --- | --- | --- | --- | --- |
| 2198 | TRIM33 | -1.00 | $1.6×10^{-8}$ | -0.65 | $1.5×10^{-4}$ |
| 2199 | ENSG00000274471.2 | 0.96 | $1.6×10^{-8}$ | 1.07 | $3.8×10^{-6}$ |
| 2200 | ENSG00000260793.3 | 1.25 | $1.6×10^{-8}$ | 1.27 | $3.3×10^{-4}$ |
| 2201 | SZT2 | -0.90 | $1.6×10^{-8}$ | -0.78 | $4.2×10^{-5}$ |
| 2202 | CNOT4 | -0.85 | $1.6×10^{-8}$ | -0.57 | $8.6×10^{-4}$ |
| 2203 | UBA6 | -1.27 | $1.6×10^{-8}$ | -0.94 | $9.2×10^{-6}$ |
| 2204 | ENSG00000286129.1 | 0.82 | $1.6×10^{-8}$ | 0.54 | 0.003 |
| 2205 | TDRKH | 1.28 | $1.6×10^{-8}$ | 0.77 | $2.5×10^{-4}$ |
| 2206 | MYO18A | -0.70 | $1.6×10^{-8}$ | -0.82 | $7.6×10^{-6}$ |
| 2207 | WAC-AS1 | -0.61 | $1.6×10^{-8}$ | -0.86 | $8.8×10^{-7}$ |
| 2208 | USP40 | -0.88 | $1.6×10^{-8}$ | -1.10 | $1.2×10^{-5}$ |
| 2209 | RNASEH2C | 0.63 | $1.6×10^{-8}$ | 0.63 | $1.6×10^{-5}$ |
| 2210 | TAF1B | -0.64 | $1.6×10^{-8}$ | -0.72 | $2.8×10^{-5}$ |
| 2211 | ZP1 | 3.37 | $1.6×10^{-8}$ | 3.64 | $5.7×10^{-4}$ |
| 2212 | TTC7A | -1.26 | $1.6×10^{-8}$ | -1.15 | $1.7×10^{-6}$ |
| 2213 | ASPN | 1.94 | $1.7×10^{-8}$ | 1.24 | 0.001 |
| 2214 | C1ORF109 | 1.15 | $1.7×10^{-8}$ | 1.25 | $5.8×10^{-6}$ |
| 2215 | ENSG00000268583.2 | 2.10 | $1.7×10^{-8}$ | 2.49 | 0.003 |
| 2216 | SLC25A19 | 1.20 | $1.7×10^{-8}$ | 0.98 | $4.0×10^{-5}$ |
| 2217 | MSTO2P | 2.34 | $1.7×10^{-8}$ | 2.08 | $1.0×10^{-5}$ |
| 2218 | CTTNBP2NL | -1.00 | $1.7×10^{-8}$ | -0.66 | $8.8×10^{-4}$ |
| 2219 | TOMM5 | 0.50 | $1.7×10^{-8}$ | 0.46 | $5.4×10^{-4}$ |
| 2220 | MAGEH1 | 1.66 | $1.7×10^{-8}$ | 0.90 | $8.1×10^{-5}$ |
| 2221 | TIMM17B | 0.55 | $1.7×10^{-8}$ | 0.45 | $9.1×10^{-4}$ |
| 2222 | ENSG00000271858.5 | 2.17 | $1.7×10^{-8}$ | 2.65 | $7.1×10^{-4}$ |
| 2223 | DCBLD2 | -0.99 | $1.7×10^{-8}$ | -1.03 | $1.6×10^{-7}$ |
| 2224 | LINC01443 | 1.58 | $1.7×10^{-8}$ | 1.34 | $4.2×10^{-4}$ |
| 2225 | AGPAT1 | 0.77 | $1.7×10^{-8}$ | 0.58 | $1.8×10^{-5}$ |
| 2226 | ENSG00000279656.1 | 2.12 | $1.8×10^{-8}$ | 1.91 | $5.4×10^{-4}$ |
| 2227 | CMTR2 | 0.61 | $1.8×10^{-8}$ | 0.65 | $2.9×10^{-6}$ |
| 2228 | NTPCR | 1.00 | $1.8×10^{-8}$ | 0.66 | $3.4×10^{-6}$ |
| 2229 | ENSG00000263126.1 | 1.45 | $1.8×10^{-8}$ | 2.09 | $1.1×10^{-4}$ |
| 2230 | ERICH1 | -0.62 | $1.8×10^{-8}$ | -0.37 | 0.009 |
| 2231 | ENSG00000289213.1 | 2.21 | $1.8×10^{-8}$ | 2.21 | $9.8×10^{-4}$ |
| 2232 | CNOT3 | -0.57 | $1.8×10^{-8}$ | -0.61 | $1.9×10^{-6}$ |
| 2233 | HMG20A | -0.54 | $1.8×10^{-8}$ | -0.50 | $2.8×10^{-4}$ |
| 2234 | BRF1 | -0.93 | $1.8×10^{-8}$ | -1.15 | $3.7×10^{-6}$ |
| 2235 | OR51E2 | 3.14 | $1.8×10^{-8}$ | 3.55 | $4.4×10^{-4}$ |
| 2236 | GREB1 | 2.14 | $1.8×10^{-8}$ | 1.99 | $2.4×10^{-4}$ |
| 2237 | ZNF540 | 1.72 | $1.8×10^{-8}$ | 1.51 | $2.0×10^{-5}$ |
| 2238 | ZNF790 | -1.17 | $1.8×10^{-8}$ | -1.02 | $8.1×10^{-5}$ |
| 2239 | CCDC86 | 1.42 | $1.8×10^{-8}$ | 1.75 | $1.7×10^{-5}$ |
| 2240 | RSBN1L | -1.07 | $1.9×10^{-8}$ | -1.00 | $1.5×10^{-5}$ |
| 2241 | RAD17 | -0.85 | $1.9×10^{-8}$ | -1.04 | $1.7×10^{-5}$ |
| 2242 | ZNF300 | 0.95 | $1.9×10^{-8}$ | 0.83 | $1.7×10^{-5}$ |
| 2243 | MFAP3L | 1.46 | $1.9×10^{-8}$ | 1.64 | $1.6×10^{-7}$ |
| 2244 | PREB | 0.62 | $1.9×10^{-8}$ | 0.46 | $3.8×10^{-4}$ |
| 2245 | SMIM13 | 0.88 | $1.9×10^{-8}$ | 1.06 | $4.3×10^{-6}$ |
| 2246 | NDUFA4 | 0.59 | $1.9×10^{-8}$ | 0.53 | $1.1×10^{-5}$ |
| 2247 | RBX1P2 | 2.58 | $2.0×10^{-8}$ | 2.04 | 0.014 |

| Rank | Gene identifier | Versus all log2FC | Versus all q value | Versus healthy log2FC | Versus healthy q value |
|---|---|---|---|---|---|
| 2248 | SLC5A6 | 0.82 | $2.0×10^{-8}$ | 0.84 | $3.2×10^{-6}$ |
| 2249 | SYT1 | -2.12 | $2.0×10^{-8}$ | -1.65 | $5.1×10^{-6}$ |
| 2250 | CCDC97 | 0.73 | $2.0×10^{-8}$ | 0.87 | $1.6×10^{-7}$ |
| 2251 | TMEM208 | 0.49 | $2.0×10^{-8}$ | 0.49 | 0.005 |
| 2252 | DMTF1 | -0.99 | $2.0×10^{-8}$ | -0.55 | $8.8×10^{-4}$ |
| 2253 | CROCCP4 | 2.26 | $2.0×10^{-8}$ | 2.45 | 0.001 |
| 2254 | RAI1 | -0.84 | $2.1×10^{-8}$ | -0.96 | $3.0×10^{-6}$ |
| 2255 | COPB2 | -0.48 | $2.1×10^{-8}$ | -0.62 | $1.0×10^{-6}$ |
| 2256 | ABCA12 | 3.27 | $2.1×10^{-8}$ | 4.03 | $2.6×10^{-4}$ |
| 2257 | BAG2 | -1.22 | $2.1×10^{-8}$ | -1.45 | $2.9×10^{-7}$ |
| 2258 | ZNF644 | -1.19 | $2.1×10^{-8}$ | -0.82 | $6.0×10^{-5}$ |
| 2259 | CSTA | 3.38 | $2.1×10^{-8}$ | 4.24 | $8.2×10^{-5}$ |
| 2260 | XPC-AS1 | 2.10 | $2.1×10^{-8}$ | 1.50 | 0.008 |
| 2261 | SOX9 | 1.60 | $2.1×10^{-8}$ | 2.38 | $7.0×10^{-8}$ |
| 2262 | ANKRD46 | 1.00 | $2.1×10^{-8}$ | 1.12 | $3.1×10^{-5}$ |
| 2263 | TMEM185B | 1.18 | $2.1×10^{-8}$ | 0.96 | $8.8×10^{-8}$ |
| 2264 | NDUFS6 | 0.67 | $2.1×10^{-8}$ | 0.46 | 0.001 |
| 2265 | ENSG00000272103.2 | 2.70 | $2.1×10^{-8}$ | 2.10 | 0.002 |
| 2266 | PPP2R5E | -0.55 | $2.2×10^{-8}$ | -0.52 | $5.6×10^{-4}$ |
| 2267 | RAD50 | -0.69 | $2.2×10^{-8}$ | -0.87 | $6.8×10^{-6}$ |
| 2268 | EGLN3 | 3.04 | $2.2×10^{-8}$ | 4.33 | $2.3×10^{-5}$ |
| 2269 | ESR1 | -1.53 | $2.2×10^{-8}$ | -1.01 | $7.6×10^{-4}$ |
| 2270 | CSNK2B | 0.49 | $2.2×10^{-8}$ | 0.47 | $6.6×10^{-4}$ |
| 2271 | KLF6 | -1.36 | $2.2×10^{-8}$ | -1.11 | $1.3×10^{-7}$ |
| 2272 | MTRF1 | -0.83 | $2.2×10^{-8}$ | -0.68 | 0.003 |
| 2273 | CCDC91 | -0.84 | $2.2×10^{-8}$ | -0.59 | $2.4×10^{-5}$ |
| 2274 | ZDHHC6 | -0.59 | $2.2×10^{-8}$ | -0.53 | $2.3×10^{-4}$ |
| 2275 | SOS2 | -0.93 | $2.2×10^{-8}$ | -1.01 | $4.0×10^{-4}$ |
| 2276 | ZFHX4 | -1.13 | $2.2×10^{-8}$ | -1.30 | $3.0×10^{-5}$ |
| 2277 | ARL6IP6 | -0.64 | $2.2×10^{-8}$ | -0.58 | $1.1×10^{-5}$ |
| 2278 | NUBP2 | 0.78 | $2.2×10^{-8}$ | 0.47 | 0.001 |
| 2279 | CLCN6 | -1.02 | $2.3×10^{-8}$ | -0.90 | $1.4×10^{-6}$ |
| 2280 | H2BC9 | 2.18 | $2.3×10^{-8}$ | 1.72 | 0.007 |
| 2281 | IPO9-AS1 | 1.83 | $2.3×10^{-8}$ | 2.62 | $2.0×10^{-4}$ |
| 2282 | GAS2 | 1.98 | $2.4×10^{-8}$ | 2.16 | $2.7×10^{-5}$ |
| 2283 | EFCAB14 | -0.83 | $2.4×10^{-8}$ | -0.65 | $1.8×10^{-5}$ |
| 2284 | ENSG00000285771.1 | 2.96 | $2.4×10^{-8}$ | 3.13 | $1.9×10^{-4}$ |
| 2285 | ZNF268 | -0.69 | $2.4×10^{-8}$ | -0.44 | $8.8×10^{-4}$ |
| 2286 | CEP162 | -1.10 | $2.4×10^{-8}$ | -0.93 | $4.5×10^{-4}$ |
| 2287 | HCCAT5 | 2.50 | $2.4×10^{-8}$ | 2.94 | $9.0×10^{-5}$ |
| 2288 | FOXH1 | 2.22 | $2.4×10^{-8}$ | 2.11 | 0.001 |
| 2289 | AGER | 1.18 | $2.4×10^{-8}$ | 1.61 | $6.2×10^{-5}$ |
| 2290 | POLR1G | 1.46 | $2.4×10^{-8}$ | 1.55 | $5.1×10^{-6}$ |
| 2291 | POU2F1 | -1.62 | $2.4×10^{-8}$ | -1.04 | $2.4×10^{-5}$ |
| 2292 | ENSG00000279267.1 | 1.79 | $2.4×10^{-8}$ | 1.34 | $5.9×10^{-4}$ |
| 2293 | ENSG00000284934.2 | 3.32 | $2.4×10^{-8}$ | 3.74 | $8.6×10^{-5}$ |
| 2294 | ENSG00000233682.3 | 2.85 | $2.4×10^{-8}$ | 2.35 | 0.004 |
| 2295 | RNF26 | 0.87 | $2.4×10^{-8}$ | 0.68 | $2.1×10^{-5}$ |
| 2296 | RRP7A | 0.63 | $2.5×10^{-8}$ | 0.77 | $1.7×10^{-4}$ |
| 2297 | MSX2 | 1.95 | $2.5×10^{-8}$ | 2.28 | $1.2×10^{-4}$ |

| Rank | Gene identifier | Versus all log2FC | Versus all q value | Versus healthy log2FC | Versus healthy q value |
|---|---|---|---|---|---|
| 2298 | ZSCAN30 | -0.81 | $2.5×10^{-8}$ | -0.96 | $7.4×10^{-6}$ |
| 2299 | ESPN | 3.07 | $2.5×10^{-8}$ | 3.76 | $1.1×10^{-4}$ |
| 2300 | FXYD3 | 2.81 | $2.5×10^{-8}$ | 3.27 | $3.0×10^{-4}$ |
| 2301 | CEMIP | -1.98 | $2.5×10^{-8}$ | -0.94 | 0.003 |
| 2302 | ACVR1C | 1.31 | $2.5×10^{-8}$ | 1.14 | $6.2×10^{-4}$ |
| 2303 | THOC1 | -0.58 | $2.5×10^{-8}$ | -0.51 | $4.9×10^{-4}$ |
| 2304 | ATP11B | -0.75 | $2.6×10^{-8}$ | -0.86 | $7.3×10^{-5}$ |
| 2305 | PUM2 | -0.96 | $2.6×10^{-8}$ | -0.90 | $1.1×10^{-5}$ |
| 2306 | CENPC | -0.74 | $2.6×10^{-8}$ | -0.81 | 0.001 |
| 2307 | RBM38 | 0.79 | $2.6×10^{-8}$ | 0.77 | $8.0×10^{-5}$ |
| 2308 | KIF1B | -1.11 | $2.6×10^{-8}$ | -1.40 | $1.3×10^{-5}$ |
| 2309 | KIAA1328 | -0.78 | $2.6×10^{-8}$ | -0.94 | $1.2×10^{-5}$ |
| 2310 | TTC26 | -0.67 | $2.6×10^{-8}$ | -0.74 | $5.2×10^{-5}$ |
| 2311 | NUDT21 | -0.49 | $2.6×10^{-8}$ | -0.55 | $9.3×10^{-5}$ |
| 2312 | WDR48 | -0.92 | $2.7×10^{-8}$ | -0.68 | $2.1×10^{-4}$ |
| 2313 | ENTR1 | 0.64 | $2.7×10^{-8}$ | 0.44 | 0.002 |
| 2314 | MCM9 | -1.17 | $2.7×10^{-8}$ | -0.91 | $2.4×10^{-4}$ |
| 2315 | ARRDC3 | -1.49 | $2.7×10^{-8}$ | -0.93 | $5.6×10^{-6}$ |
| 2316 | PYY2 | 2.17 | $2.7×10^{-8}$ | 2.97 | $6.6×10^{-4}$ |
| 2317 | ENSG00000217702.3 | 1.72 | $2.7×10^{-8}$ | 1.93 | $5.5×10^{-4}$ |
| 2318 | MSN | -0.41 | $2.7×10^{-8}$ | -0.35 | $1.3×10^{-4}$ |
| 2319 | ENSG00000228998.4 | 1.68 | $2.7×10^{-8}$ | 1.33 | $3.0×10^{-5}$ |
| 2320 | RC3H1 | -0.84 | $2.7×10^{-8}$ | -0.65 | $6.5×10^{-4}$ |
| 2321 | ENSG00000235979.9 | 2.88 | $2.8×10^{-8}$ | 3.05 | $5.2×10^{-4}$ |
| 2322 | TMEM100 | 1.87 | $2.8×10^{-8}$ | 1.53 | $2.9×10^{-5}$ |
| 2323 | KCNE4 | 2.13 | $2.8×10^{-8}$ | 2.68 | $1.0×10^{-6}$ |
| 2324 | LINC02916 | 1.09 | $2.9×10^{-8}$ | 0.74 | 0.009 |
| 2325 | SLC35B3 | -0.45 | $2.9×10^{-8}$ | -0.61 | $1.9×10^{-5}$ |
| 2326 | SBDS | 0.89 | $2.9×10^{-8}$ | 0.61 | $1.2×10^{-5}$ |
| 2327 | RPL23P2 | 2.42 | $2.9×10^{-8}$ | 2.27 | 0.003 |
| 2328 | CDC42BPG | 1.55 | $2.9×10^{-8}$ | 1.56 | $3.4×10^{-4}$ |
| 2329 | H1-4 | 2.28 | $2.9×10^{-8}$ | 2.59 | $7.1×10^{-4}$ |
| 2330 | SUGCT | 1.54 | $2.9×10^{-8}$ | 0.80 | $5.2×10^{-5}$ |
| 2331 | MRPS36 | 0.35 | $2.9×10^{-8}$ | 0.42 | $5.4×10^{-5}$ |
| 2332 | NUDCD2 | 0.44 | $2.9×10^{-8}$ | 0.32 | 0.005 |
| 2333 | AP1B1 | 0.39 | $2.9×10^{-8}$ | 0.26 | 0.002 |
| 2334 | TSPAN11 | 2.77 | $3.0×10^{-8}$ | 2.49 | 0.001 |
| 2335 | HDDC2 | -0.58 | $3.0×10^{-8}$ | -0.50 | $8.3×10^{-5}$ |
| 2336 | CCDC18 | -0.78 | $3.0×10^{-8}$ | -0.83 | $1.5×10^{-5}$ |
| 2337 | TDGF1P7 | 3.23 | $3.1×10^{-8}$ | 3.34 | $4.0×10^{-4}$ |
| 2338 | POLB | 0.69 | $3.1×10^{-8}$ | 0.58 | $6.9×10^{-5}$ |
| 2339 | DNAJB5 | 0.96 | $3.1×10^{-8}$ | 1.20 | $2.5×10^{-6}$ |
| 2340 | MKS1 | 0.90 | $3.1×10^{-8}$ | 0.56 | $1.9×10^{-5}$ |
| 2341 | FASTKD2 | -0.71 | $3.1×10^{-8}$ | -0.68 | $8.0×10^{-5}$ |
| 2342 | HOXA9 | 0.79 | $3.1×10^{-8}$ | 0.74 | $5.0×10^{-4}$ |
| 2343 | SNHG11 | 0.57 | $3.1×10^{-8}$ | 0.55 | 0.002 |
| 2344 | ENSG00000229689.3 | 0.89 | $3.1×10^{-8}$ | 0.72 | 0.002 |
| 2345 | ENSG00000289009.1 | 1.35 | $3.1×10^{-8}$ | 1.02 | 0.004 |
| 2346 | NUP160 | -1.17 | $3.2×10^{-8}$ | -1.00 | $3.9×10^{-6}$ |
| 2347 | M1AP | 2.15 | $3.2×10^{-8}$ | 3.18 | $8.2×10^{-5}$ |

| Rank | Gene identifier | Versus all log2FC | Versus all q value | Versus healthy log2FC | Versus healthy q value |
| --- | --- | --- | --- | --- | --- |
| 2348 | ENSG00000256955.2 | 3.39 | $3.2×10^{-8}$ | 5.27 | $2.3×10^{-7}$ |
| 2349 | CCDC66 | -0.78 | $3.2×10^{-8}$ | -0.61 | $9.1×10^{-4}$ |
| 2350 | TIMM50 | 0.75 | $3.2×10^{-8}$ | 0.71 | $1.4×10^{-4}$ |
| 2351 | ARFRP1 | -0.58 | $3.2×10^{-8}$ | -0.59 | $7.6×10^{-6}$ |
| 2352 | HOXA4 | 1.16 | $3.2×10^{-8}$ | 1.41 | $5.5×10^{-5}$ |
| 2353 | FMC1 | 0.71 | $3.3×10^{-8}$ | 0.65 | $3.2×10^{-4}$ |
| 2354 | LINC01391 | 2.30 | $3.3×10^{-8}$ | 1.67 | 0.001 |
| 2355 | ENSG00000268858.2 | -1.14 | $3.3×10^{-8}$ | -1.03 | $1.4×10^{-5}$ |
| 2356 | ZNF513 | 0.48 | $3.3×10^{-8}$ | 0.61 | $1.3×10^{-5}$ |
| 2357 | TPRG1LP1 | 2.53 | $3.3×10^{-8}$ | 2.72 | 0.007 |
| 2358 | TFAP2E | 2.23 | $3.3×10^{-8}$ | 2.65 | 0.002 |
| 2359 | SNHG25 | 1.72 | $3.3×10^{-8}$ | 2.33 | $4.7×10^{-5}$ |
| 2360 | FBN1-DT | 1.54 | $3.3×10^{-8}$ | 1.76 | $1.4×10^{-4}$ |
| 2361 | CFAP69 | -0.98 | $3.3×10^{-8}$ | -0.55 | 0.017 |
| 2362 | ENSG00000273702.1 | 1.79 | $3.4×10^{-8}$ | 1.42 | $4.0×10^{-4}$ |
| 2363 | ENSG00000285955.1 | 2.29 | $3.4×10^{-8}$ | 1.98 | $2.3×10^{-4}$ |
| 2364 | RPE | -0.71 | $3.4×10^{-8}$ | -0.51 | $5.7×10^{-4}$ |
| 2365 | CPNE8 | -0.93 | $3.4×10^{-8}$ | -0.81 | $2.8×10^{-5}$ |
| 2366 | TCF7L2 | -0.73 | $3.4×10^{-8}$ | -0.82 | $4.1×10^{-5}$ |
| 2367 | ENSG00000236512.1 | 2.74 | $3.4×10^{-8}$ | 2.89 | $1.8×10^{-4}$ |
| 2368 | SYS1 | 0.51 | $3.4×10^{-8}$ | 0.56 | $4.2×10^{-5}$ |
| 2369 | NAIF1 | 0.65 | $3.4×10^{-8}$ | 0.57 | $5.9×10^{-5}$ |
| 2370 | CSNK2A1 | -0.81 | $3.4×10^{-8}$ | -0.70 | $2.8×10^{-5}$ |
| 2371 | CTBP1 | -0.87 | $3.4×10^{-8}$ | -1.18 | $1.3×10^{-7}$ |
| 2372 | ENSG00000280387.1 | 2.97 | $3.4×10^{-8}$ | 3.21 | 0.002 |
| 2373 | BTRC | -0.94 | $3.4×10^{-8}$ | -1.00 | $1.6×10^{-5}$ |
| 2374 | HES1 | 2.56 | $3.4×10^{-8}$ | 3.12 | $1.1×10^{-4}$ |
| 2375 | MT1L | 1.26 | $3.4×10^{-8}$ | 1.17 | 0.001 |
| 2376 | ARHGAP21 | -1.09 | $3.5×10^{-8}$ | -1.20 | $6.3×10^{-5}$ |
| 2377 | DUS3L | 0.79 | $3.5×10^{-8}$ | 0.90 | $1.7×10^{-4}$ |
| 2378 | BMP2K | -0.96 | $3.5×10^{-8}$ | -0.84 | $2.5×10^{-5}$ |
| 2379 | ENSG00000280054.1 | 2.67 | $3.5×10^{-8}$ | 2.16 | 0.005 |
| 2380 | ENSG00000273297.3 | 1.85 | $3.6×10^{-8}$ | 0.79 | 0.022 |
| 2381 | RUSF1 | 0.55 | $3.6×10^{-8}$ | 0.44 | $3.1×10^{-4}$ |
| 2382 | HINT1 | 0.62 | $3.6×10^{-8}$ | 0.48 | $1.4×10^{-4}$ |
| 2383 | ATP2B2 | 2.59 | $3.6×10^{-8}$ | 4.46 | $4.9×10^{-5}$ |
| 2384 | DST | -0.91 | $3.6×10^{-8}$ | -1.17 | $1.8×10^{-5}$ |
| 2385 | IGFL2 | 2.83 | $3.6×10^{-8}$ | 3.73 | $3.0×10^{-6}$ |
| 2386 | PPIA | 0.43 | $3.6×10^{-8}$ | 0.38 | $3.7×10^{-4}$ |
| 2387 | NPTXR | 1.46 | $3.7×10^{-8}$ | 0.97 | $4.4×10^{-5}$ |
| 2388 | C9ORF40 | 1.14 | $3.7×10^{-8}$ | 0.55 | $1.4×10^{-4}$ |
| 2389 | ENSG00000244268.1 | 2.57 | $3.7×10^{-8}$ | 2.72 | $8.4×10^{-4}$ |
| 2390 | CPED1 | -1.22 | $3.7×10^{-8}$ | -1.00 | $1.5×10^{-5}$ |
| 2391 | PAXBP1 | 0.61 | $3.7×10^{-8}$ | 0.88 | $1.8×10^{-7}$ |
| 2392 | FASTKD3 | 0.66 | $3.7×10^{-8}$ | 0.65 | $8.2×10^{-5}$ |
| 2393 | C12ORF76 | 1.00 | $3.7×10^{-8}$ | 1.15 | $7.9×10^{-7}$ |
| 2394 | ENSG00000265100.1 | 3.09 | $3.8×10^{-8}$ | 3.78 | $5.0×10^{-5}$ |
| 2395 | ENSG00000241679.2 | 2.92 | $3.8×10^{-8}$ | 3.01 | $2.3×10^{-4}$ |
| 2396 | PRPS1 | 0.71 | $3.8×10^{-8}$ | 0.56 | $4.4×10^{-5}$ |
| 2397 | KIF25 | 2.97 | $3.8×10^{-8}$ | 3.09 | 0.001 |

| Rank | Gene identifier | Versus all log2FC | Versus all q value | Versus healthy log2FC | Versus healthy q value |
| --- | --- | --- | --- | --- | --- |
| 2398 | METTL25 | -0.92 | $3.8×10^{-8}$ | -0.98 | $1.1×10^{-4}$ |
| 2399 | SLC9A9 | -1.45 | $3.8×10^{-8}$ | -1.57 | $1.3×10^{-5}$ |
| 2400 | IFT74 | -1.21 | $3.8×10^{-8}$ | -1.14 | $2.4×10^{-5}$ |
| 2401 | SPATA5 | -0.86 | $3.8×10^{-8}$ | -0.77 | 0.001 |
| 2402 | IQANK1 | 1.73 | $3.9×10^{-8}$ | 1.26 | 0.015 |
| 2403 | ZNF43 | -1.38 | $3.9×10^{-8}$ | -1.39 | $7.9×10^{-5}$ |
| 2404 | FAM13B | -0.72 | $3.9×10^{-8}$ | -0.54 | 0.004 |
| 2405 | KLF17 | 2.63 | $3.9×10^{-8}$ | 1.81 | 0.004 |
| 2406 | ZZEF1 | -0.64 | $3.9×10^{-8}$ | -0.82 | $7.0×10^{-5}$ |
| 2407 | FUBP1 | -1.56 | $3.9×10^{-8}$ | -1.04 | $4.0×10^{-6}$ |
| 2408 | MALT1 | -1.17 | $3.9×10^{-8}$ | -0.94 | $4.2×10^{-5}$ |
| 2409 | KAZALD1 | 1.32 | $3.9×10^{-8}$ | 0.47 | 0.017 |
| 2410 | INO80C | 1.00 | $3.9×10^{-8}$ | 1.27 | $4.9×10^{-6}$ |
| 2411 | C8A | 2.99 | $3.9×10^{-8}$ | 3.61 | $3.2×10^{-6}$ |
| 2412 | ENSG00000285587.1 | 2.82 | $3.9×10^{-8}$ | 3.03 | $2.2×10^{-4}$ |
| 2413 | TRAPPC11 | -0.61 | $3.9×10^{-8}$ | -0.61 | $7.4×10^{-4}$ |
| 2414 | LDB1 | 1.19 | $3.9×10^{-8}$ | 0.98 | $5.4×10^{-8}$ |
| 2415 | CEP192 | -0.91 | $3.9×10^{-8}$ | -0.98 | $1.5×10^{-4}$ |
| 2416 | ATP6V0C | 0.79 | $3.9×10^{-8}$ | 0.82 | $1.2×10^{-5}$ |
| 2417 | MAP2K5 | -1.10 | $4.0×10^{-8}$ | -1.45 | $1.4×10^{-5}$ |
| 2418 | ZNF595 | -1.14 | $4.0×10^{-8}$ | -1.04 | $2.7×10^{-4}$ |
| 2419 | THOC6 | 0.84 | $4.0×10^{-8}$ | 0.44 | 0.056 |
| 2420 | IL12A-AS1 | 2.85 | $4.0×10^{-8}$ | 3.01 | $3.1×10^{-4}$ |
| 2421 | ZNF329 | -0.58 | $4.0×10^{-8}$ | -0.69 | $3.0×10^{-6}$ |
| 2422 | PPP3CA | -0.78 | $4.1×10^{-8}$ | -0.78 | $2.3×10^{-5}$ |
| 2423 | ZNF431 | -0.64 | $4.1×10^{-8}$ | -0.41 | 0.013 |
| 2424 | LINC01607 | 2.91 | $4.1×10^{-8}$ | 4.13 | $5.1×10^{-7}$ |
| 2425 | ENSG00000279187.1 | 2.54 | $4.1×10^{-8}$ | 2.97 | $7.0×10^{-5}$ |
| 2426 | THAP7-AS1 | 1.23 | $4.1×10^{-8}$ | 0.71 | $6.5×10^{-5}$ |
| 2427 | DYRK3-AS1 | 3.53 | $4.1×10^{-8}$ | 4.19 | $4.0×10^{-4}$ |
| 2428 | UQCRQ | 0.72 | $4.1×10^{-8}$ | 0.64 | $7.0×10^{-5}$ |
| 2429 | SNHG19 | 1.34 | $4.1×10^{-8}$ | 1.14 | $2.0×10^{-6}$ |
| 2430 | SRSF11 | -0.41 | $4.2×10^{-8}$ | -0.32 | 0.003 |
| 2431 | SLC26A9 | 2.90 | $4.2×10^{-8}$ | 3.53 | $1.5×10^{-5}$ |
| 2432 | ZNF605 | -0.89 | $4.2×10^{-8}$ | -1.02 | $4.9×10^{-5}$ |
| 2433 | LINC02846 | 2.44 | $4.2×10^{-8}$ | 2.05 | $1.1×10^{-4}$ |
| 2434 | ORC2 | -0.71 | $4.2×10^{-8}$ | -0.66 | 0.001 |
| 2435 | CAPZA2 | -0.44 | $4.2×10^{-8}$ | -0.48 | $7.0×10^{-5}$ |
| 2436 | AMPD2 | 0.65 | $4.2×10^{-8}$ | 0.55 | $1.6×10^{-5}$ |
| 2437 | LIVAR | 3.25 | $4.2×10^{-8}$ | 4.27 | $1.2×10^{-6}$ |
| 2438 | TP53I3 | 1.39 | $4.3×10^{-8}$ | 0.79 | $5.1×10^{-7}$ |
| 2439 | SMURF2 | -0.87 | $4.3×10^{-8}$ | -0.70 | $2.2×10^{-4}$ |
| 2440 | ENSG00000272334.1 | 3.05 | $4.3×10^{-8}$ | 3.40 | $7.8×10^{-4}$ |
| 2441 | ENSG00000269925.1 | 2.05 | $4.3×10^{-8}$ | 2.46 | $1.9×10^{-4}$ |
| 2442 | ENSG00000283103.4 | 0.79 | $4.4×10^{-8}$ | 0.65 | 0.001 |
| 2443 | YTHDF3-DT | 1.62 | $4.4×10^{-8}$ | 1.30 | 0.005 |
| 2444 | NRF1 | -0.72 | $4.4×10^{-8}$ | -0.45 | 0.002 |
| 2445 | RPRD2 | -0.64 | $4.4×10^{-8}$ | -0.53 | 0.003 |
| 2446 | LARP6 | 0.46 | $4.4×10^{-8}$ | 0.38 | $9.1×10^{-4}$ |
| 2447 | ENSG00000286048.1 | 3.44 | $4.4×10^{-8}$ | 5.38 | $1.4×10^{-5}$ |

| Rank | Gene identifier | Versus all log2FC | Versus all q value | Versus healthy log2FC | Versus healthy q value |
| --- | --- | --- | --- | --- | --- |
| 2448 | AQP3 | 2.10 | $4.4×10^{-8}$ | 2.29 | $4.8×10^{-7}$ |
| 2449 | ALS2 | -0.75 | $4.5×10^{-8}$ | -0.74 | $7.6×10^{-5}$ |
| 2450 | ZSWIM6 | -1.35 | $4.5×10^{-8}$ | -0.97 | $1.6×10^{-4}$ |
| 2451 | PPP1R8 | 0.51 | $4.5×10^{-8}$ | 0.48 | $1.4×10^{-5}$ |
| 2452 | H3C12 | 2.83 | $4.6×10^{-8}$ | 2.66 | $8.6×10^{-4}$ |
| 2453 | ZFYVE19 | 0.93 | $4.6×10^{-8}$ | 0.84 | $3.0×10^{-6}$ |
| 2454 | SRC | 0.89 | $4.6×10^{-8}$ | 0.77 | $4.3×10^{-6}$ |
| 2455 | CLN6 | 0.62 | $4.6×10^{-8}$ | 0.31 | 0.013 |
| 2456 | GPATCH8 | -0.71 | $4.6×10^{-8}$ | -0.49 | 0.006 |
| 2457 | WDR83OS | 0.53 | $4.7×10^{-8}$ | 0.43 | $8.2×10^{-4}$ |
| 2458 | HMGCR | -1.01 | $4.7×10^{-8}$ | -1.33 | $2.3×10^{-6}$ |
| 2459 | SNHG16 | 1.22 | $4.7×10^{-8}$ | 1.29 | $7.3×10^{-7}$ |
| 2460 | ENSG00000263011.2 | 2.68 | $4.8×10^{-8}$ | 2.94 | $5.9×10^{-5}$ |
| 2461 | ATG5 | -0.42 | $4.8×10^{-8}$ | -0.37 | $3.4×10^{-4}$ |
| 2462 | ENSG00000232528.3 | 2.78 | $4.8×10^{-8}$ | 2.89 | $2.7×10^{-5}$ |
| 2463 | CHPT1 | 0.41 | $4.8×10^{-8}$ | 0.36 | $1.1×10^{-4}$ |
| 2464 | FGFR1OP2 | 0.41 | $4.8×10^{-8}$ | 0.46 | $1.7×10^{-5}$ |
| 2465 | CYC1 | 0.61 | $4.8×10^{-8}$ | 0.34 | 0.005 |
| 2466 | GABPB1-IT1 | -0.91 | $4.8×10^{-8}$ | -0.60 | $7.9×10^{-4}$ |
| 2467 | ZNF720 | -0.96 | $4.8×10^{-8}$ | -0.53 | 0.004 |
| 2468 | TBC1D22A-DT | 1.88 | $4.8×10^{-8}$ | 2.12 | $1.1×10^{-4}$ |
| 2469 | HSPB3 | 1.35 | $4.8×10^{-8}$ | 0.84 | $6.6×10^{-6}$ |
| 2470 | LINC00519 | 1.89 | $4.9×10^{-8}$ | 1.78 | $7.0×10^{-5}$ |
| 2471 | ENO3 | 1.52 | $4.9×10^{-8}$ | 1.40 | $7.3×10^{-5}$ |
| 2472 | OSBPL11 | 0.45 | $5.0×10^{-8}$ | 0.30 | 0.003 |
| 2473 | ARHGAP29 | -0.73 | $5.0×10^{-8}$ | -0.90 | $1.6×10^{-6}$ |
| 2474 | COG3 | -0.82 | $5.0×10^{-8}$ | -0.68 | $5.5×10^{-5}$ |
| 2475 | ZSCAN5A | -0.84 | $5.0×10^{-8}$ | -0.87 | $2.9×10^{-4}$ |
| 2476 | ENSG00000280184.2 | 2.08 | $5.1×10^{-8}$ | 1.45 | $4.7×10^{-4}$ |
| 2477 | SAMD4A | -1.39 | $5.1×10^{-8}$ | -0.88 | $1.2×10^{-5}$ |
| 2478 | PDZD11 | 0.62 | $5.1×10^{-8}$ | 0.37 | $5.4×10^{-4}$ |
| 2479 | PDZRN3 | -1.28 | $5.1×10^{-8}$ | -1.25 | $2.9×10^{-5}$ |
| 2480 | ID2 | 1.61 | $5.1×10^{-8}$ | 1.68 | $1.9×10^{-6}$ |
| 2481 | RAB3A | 1.63 | $5.1×10^{-8}$ | 1.32 | $4.7×10^{-5}$ |
| 2482 | UCHL5 | -0.55 | $5.1×10^{-8}$ | -0.62 | $4.9×10^{-6}$ |
| 2483 | HUWE1 | -0.74 | $5.2×10^{-8}$ | -0.81 | $2.6×10^{-5}$ |
| 2484 | ENSG00000273958.1 | 2.95 | $5.2×10^{-8}$ | 3.81 | $1.2×10^{-6}$ |
| 2485 | AFF4 | -1.02 | $5.2×10^{-8}$ | -0.66 | $8.0×10^{-4}$ |
| 2486 | IP6K1 | -0.66 | $5.2×10^{-8}$ | -0.44 | $2.7×10^{-5}$ |
| 2487 | DOCK5 | -0.72 | $5.2×10^{-8}$ | -0.89 | $3.2×10^{-5}$ |
| 2488 | SH2D2A | 1.78 | $5.2×10^{-8}$ | 1.40 | 0.011 |
| 2489 | RFC1 | -0.67 | $5.3×10^{-8}$ | -0.71 | $7.3×10^{-5}$ |
| 2490 | CTC1 | 1.03 | $5.3×10^{-8}$ | 0.67 | $2.5×10^{-5}$ |
| 2491 | ETNPPL | 3.23 | $5.3×10^{-8}$ | 3.80 | $3.5×10^{-5}$ |
| 2492 | NDC80 | -1.27 | $5.4×10^{-8}$ | -1.55 | $5.4×10^{-7}$ |
| 2493 | TRIO | -0.77 | $5.4×10^{-8}$ | -0.95 | $2.0×10^{-6}$ |
| 2494 | TIGD2 | 1.14 | $5.4×10^{-8}$ | 1.18 | $4.9×10^{-6}$ |
| 2495 | ENSG00000234869.1 | 2.79 | $5.4×10^{-8}$ | 1.62 | 0.021 |
| 2496 | C8G | 2.15 | $5.4×10^{-8}$ | 2.87 | 0.001 |
| 2497 | RPS20 | 0.64 | $5.4×10^{-8}$ | 0.53 | $2.6×10^{-5}$ |

| Rank | Gene identifier | Versus all log2FC | Versus all q value | Versus healthy log2FC | Versus healthy q value |
|---|---|---|---|---|---|
| 2498 | ASPHD1 | 0.81 | $5.4×10^{-8}$ | 1.14 | $1.5×10^{-4}$ |
| 2499 | RNFT1 | 0.69 | $5.5×10^{-8}$ | 0.48 | 0.002 |
| 2500 | PDXP-DT | 2.91 | $5.5×10^{-8}$ | 2.59 | 0.003 |
| 2501 | SH3RF3 | -0.76 | $5.5×10^{-8}$ | -0.69 | $5.2×10^{-4}$ |
| 2502 | FLRT1 | 3.41 | $5.5×10^{-8}$ | 4.56 | $2.8×10^{-6}$ |
| 2503 | ARHGAP44 | 1.46 | $5.5×10^{-8}$ | 1.11 | $2.0×10^{-4}$ |
| 2504 | TMEM39A | -0.85 | $5.5×10^{-8}$ | -0.88 | $4.3×10^{-5}$ |
| 2505 | SARNP | -0.44 | $5.5×10^{-8}$ | -0.40 | $3.6×10^{-4}$ |
| 2506 | MTR | -0.62 | $5.5×10^{-8}$ | -0.68 | 0.002 |
| 2507 | ARID3A | -1.40 | $5.5×10^{-8}$ | -1.40 | $4.0×10^{-7}$ |
| 2508 | PLCB4 | -1.11 | $5.5×10^{-8}$ | -1.43 | $6.7×10^{-6}$ |
| 2509 | PLCB1 | -1.39 | $5.5×10^{-8}$ | -1.80 | $1.8×10^{-6}$ |
| 2510 | STK24 | -0.92 | $5.6×10^{-8}$ | -0.75 | $4.9×10^{-7}$ |
| 2511 | MIPEPP3 | 0.99 | $5.6×10^{-8}$ | 1.07 | $7.5×10^{-4}$ |
| 2512 | HOXB7 | 0.77 | $5.7×10^{-8}$ | 0.69 | $8.3×10^{-5}$ |
| 2513 | FARP2 | -0.90 | $5.7×10^{-8}$ | -1.02 | $3.7×10^{-5}$ |
| 2514 | SASS6 | -1.15 | $5.7×10^{-8}$ | -1.22 | $3.2×10^{-5}$ |
| 2515 | ODC1-DT | 1.35 | $5.7×10^{-8}$ | 0.97 | $1.4×10^{-4}$ |
| 2516 | LINC00926 | 1.53 | $5.8×10^{-8}$ | 1.87 | $8.4×10^{-5}$ |
| 2517 | NAA10 | 0.60 | $5.8×10^{-8}$ | 0.41 | $4.1×10^{-4}$ |
| 2518 | RASL11A | 1.38 | $5.9×10^{-8}$ | 0.96 | $3.9×10^{-4}$ |
| 2519 | CHST3 | 0.72 | $5.9×10^{-8}$ | 0.60 | $9.2×10^{-5}$ |
| 2520 | MRPL45 | -0.57 | $5.9×10^{-8}$ | -0.69 | $2.2×10^{-5}$ |
| 2521 | USP46 | 0.63 | $5.9×10^{-8}$ | 0.73 | $4.2×10^{-7}$ |
| 2522 | COL27A1 | -0.94 | $5.9×10^{-8}$ | -0.64 | $3.4×10^{-4}$ |
| 2523 | VPS13C | -0.74 | $5.9×10^{-8}$ | -0.85 | $2.6×10^{-4}$ |
| 2524 | DISC1 | -1.43 | $6.0×10^{-8}$ | -1.11 | $2.7×10^{-5}$ |
| 2525 | TEX261 | 0.62 | $6.0×10^{-8}$ | 0.39 | $2.4×10^{-4}$ |
| 2526 | MYCBP2 | -1.20 | $6.0×10^{-8}$ | -1.02 | $3.9×10^{-4}$ |
| 2527 | VPS50 | -0.82 | $6.0×10^{-8}$ | -0.98 | $9.7×10^{-6}$ |
| 2528 | MEG9 | -2.10 | $6.0×10^{-8}$ | -1.42 | $7.9×10^{-5}$ |
| 2529 | ENSG00000288398.1 | 0.94 | $6.0×10^{-8}$ | 0.55 | $1.4×10^{-4}$ |
| 2530 | RABEP1 | -0.69 | $6.1×10^{-8}$ | -0.84 | $1.8×10^{-5}$ |
| 2531 | DEF8 | 0.39 | $6.1×10^{-8}$ | 0.29 | 0.002 |
| 2532 | PALS2 | -0.86 | $6.1×10^{-8}$ | -0.78 | $1.4×10^{-4}$ |
| 2533 | ZNF181 | 0.84 | $6.1×10^{-8}$ | 0.74 | $1.0×10^{-4}$ |
| 2534 | RAB14 | -0.36 | $6.2×10^{-8}$ | -0.42 | $1.7×10^{-5}$ |
| 2535 | LAMTOR5 | 0.49 | $6.2×10^{-8}$ | 0.45 | $3.7×10^{-4}$ |
| 2536 | WASH5P | 0.74 | $6.2×10^{-8}$ | 1.10 | $1.6×10^{-7}$ |
| 2537 | FBXW11 | -0.52 | $6.2×10^{-8}$ | -0.54 | $2.0×10^{-4}$ |
| 2538 | EMC2 | -0.72 | $6.2×10^{-8}$ | -0.72 | $7.4×10^{-4}$ |
| 2539 | PPP1R2 | 0.51 | $6.2×10^{-8}$ | 0.44 | $4.7×10^{-5}$ |
| 2540 | RUNX1 | -1.66 | $6.3×10^{-8}$ | -1.07 | $1.0×10^{-4}$ |
| 2541 | RASSF8 | -1.04 | $6.3×10^{-8}$ | -0.61 | 0.001 |
| 2542 | ZNF616 | -0.61 | $6.3×10^{-8}$ | -0.58 | $1.9×10^{-4}$ |
| 2543 | UNK | -1.05 | $6.3×10^{-8}$ | -0.81 | $1.3×10^{-6}$ |
| 2544 | TMEM87B | -0.90 | $6.4×10^{-8}$ | -0.76 | $3.3×10^{-5}$ |
| 2545 | PTP4A2 | -0.36 | $6.4×10^{-8}$ | -0.41 | $4.8×10^{-5}$ |
| 2546 | TBC1D19 | -0.79 | $6.4×10^{-8}$ | -0.93 | $3.4×10^{-5}$ |
| 2547 | MON1A | 0.87 | $6.4×10^{-8}$ | 0.51 | $5.0×10^{-4}$ |

| Rank | Gene identifier | Versus all log2FC | Versus all q value | Versus healthy log2FC | Versus healthy q value |
| --- | --- | --- | --- | --- | --- |
| 2548 | SELPLG | 0.86 | $6.4×10^{-8}$ | 0.61 | $4.4×10^{-4}$ |
| 2549 | TSPAN17 | 0.69 | $6.4×10^{-8}$ | 0.65 | $1.9×10^{-4}$ |
| 2550 | ZBTB20 | -1.30 | $6.5×10^{-8}$ | -1.19 | $4.7×10^{-7}$ |
| 2551 | FLI1 | -0.87 | $6.7×10^{-8}$ | -0.86 | $2.3×10^{-5}$ |
| 2552 | DOCK9-DT | 1.66 | $6.8×10^{-8}$ | 1.95 | $1.8×10^{-4}$ |
| 2553 | ARHGEF12 | -0.50 | $6.8×10^{-8}$ | -0.61 | $2.5×10^{-4}$ |
| 2554 | SMU1 | -0.35 | $6.9×10^{-8}$ | -0.26 | 0.003 |
| 2555 | ARHGEF40 | -0.90 | $6.9×10^{-8}$ | -0.85 | $6.2×10^{-6}$ |
| 2556 | PDE4A | -0.79 | $6.9×10^{-8}$ | -0.80 | $1.9×10^{-5}$ |
| 2557 | CYP4F3 | 3.10 | $6.9×10^{-8}$ | 3.12 | 0.001 |
| 2558 | RAPGEFL1 | 1.10 | $7.0×10^{-8}$ | 1.23 | $4.3×10^{-6}$ |
| 2559 | MAP1LC3C | 2.17 | $7.0×10^{-8}$ | 1.30 | 0.001 |
| 2560 | RAMAC | 0.70 | $7.0×10^{-8}$ | 0.87 | $1.3×10^{-5}$ |
| 2561 | ENSG00000286045.1 | 1.78 | $7.0×10^{-8}$ | 1.27 | 0.01 |
| 2562 | B9D1 | 0.86 | $7.0×10^{-8}$ | 0.50 | 0.003 |
| 2563 | TEFM | -0.75 | $7.0×10^{-8}$ | -0.69 | 0.002 |
| 2564 | SLC30A3 | 2.76 | $7.1×10^{-8}$ | 3.74 | $8.6×10^{-4}$ |
| 2565 | FAM83H | 0.97 | $7.1×10^{-8}$ | 0.66 | $5.9×10^{-4}$ |
| 2566 | SRA1 | 0.97 | $7.1×10^{-8}$ | 1.08 | $1.3×10^{-5}$ |
| 2567 | MAMLD1 | -0.90 | $7.2×10^{-8}$ | -0.91 | $1.6×10^{-5}$ |
| 2568 | STRC | 2.70 | $7.2×10^{-8}$ | 3.67 | $7.1×10^{-6}$ |
| 2569 | FMN1 | -1.18 | $7.3×10^{-8}$ | -1.00 | $2.2×10^{-5}$ |
| 2570 | TASP1 | -0.92 | $7.3×10^{-8}$ | -1.24 | $1.9×10^{-5}$ |
| 2571 | KCNK15 | 1.24 | $7.3×10^{-8}$ | 1.08 | $3.5×10^{-4}$ |
| 2572 | HAND1 | 1.25 | $7.3×10^{-8}$ | 0.65 | 0.013 |
| 2573 | RAB33A | 1.50 | $7.3×10^{-8}$ | 1.18 | $1.6×10^{-4}$ |
| 2574 | ALYREF | -0.71 | $7.3×10^{-8}$ | -0.87 | $3.0×10^{-7}$ |
| 2575 | THUMPD3 | -0.50 | $7.3×10^{-8}$ | -0.60 | $4.9×10^{-5}$ |
| 2576 | ENSG00000244055.2 | 0.87 | $7.4×10^{-8}$ | 1.13 | $5.1×10^{-5}$ |
| 2577 | WASH3P | 0.73 | $7.4×10^{-8}$ | 1.09 | $4.3×10^{-6}$ |
| 2578 | PIAS1 | -0.90 | $7.5×10^{-8}$ | -0.69 | $5.9×10^{-4}$ |
| 2579 | KDM6A | -1.83 | $7.5×10^{-8}$ | -1.18 | $7.2×10^{-6}$ |
| 2580 | ENSG00000285793.1 | -0.98 | $7.5×10^{-8}$ | -0.85 | $2.6×10^{-4}$ |
| 2581 | RPS6KA3 | -0.68 | $7.5×10^{-8}$ | -0.87 | $1.9×10^{-5}$ |
| 2582 | FUT1 | 2.99 | $7.6×10^{-8}$ | 3.80 | $3.1×10^{-6}$ |
| 2583 | PET117 | 0.99 | $7.7×10^{-8}$ | 0.88 | $2.2×10^{-4}$ |
| 2584 | DHX8 | -0.51 | $7.7×10^{-8}$ | -0.37 | $1.0×10^{-4}$ |
| 2585 | BUD23 | 0.48 | $7.7×10^{-8}$ | 0.61 | $2.4×10^{-5}$ |
| 2586 | EOMES | 2.52 | $7.7×10^{-8}$ | 3.40 | $3.4×10^{-5}$ |
| 2587 | FAU | 0.47 | $7.8×10^{-8}$ | 0.53 | $4.3×10^{-4}$ |
| 2588 | OAZ1 | 0.43 | $7.8×10^{-8}$ | 0.46 | $6.1×10^{-5}$ |
| 2589 | GART | -0.71 | $7.9×10^{-8}$ | -0.56 | $8.5×10^{-6}$ |
| 2590 | FALEC | 1.89 | $7.9×10^{-8}$ | 1.17 | 0.015 |
| 2591 | EIF2A | -0.69 | $8.0×10^{-8}$ | -0.88 | $2.6×10^{-5}$ |
| 2592 | ENSG00000275454.1 | 1.42 | $8.1×10^{-8}$ | 1.31 | 0.003 |
| 2593 | UNC119 | 1.04 | $8.1×10^{-8}$ | 1.06 | $8.7×10^{-7}$ |
| 2594 | ENSG00000272631.1 | 1.28 | $8.3×10^{-8}$ | 1.35 | $6.2×10^{-6}$ |
| 2595 | ENSG00000289062.1 | 3.48 | $8.3×10^{-8}$ | 3.96 | $6.6×10^{-5}$ |
| 2596 | ZNHIT3 | 0.49 | $8.3×10^{-8}$ | 0.55 | $9.3×10^{-5}$ |
| 2597 | GATAD2B | -0.88 | $8.3×10^{-8}$ | -0.56 | $1.5×10^{-4}$ |

| Rank | Gene identifier | Versus all log2FC | Versus all q value | Versus healthy log2FC | Versus healthy q value |
| --- | --- | --- | --- | --- | --- |
| 2598 | MCEE | 1.18 | $8.3×10^{-8}$ | 0.65 | $1.7×10^{-4}$ |
| 2599 | PSMG3-AS1 | 1.21 | $8.4×10^{-8}$ | 0.81 | $3.4×10^{-5}$ |
| 2600 | CDK17 | -1.47 | $8.4×10^{-8}$ | -1.15 | $1.1×10^{-4}$ |
| 2601 | ABCF1 | -0.87 | $8.4×10^{-8}$ | -0.57 | $1.1×10^{-5}$ |
| 2602 | PLIN3 | -0.72 | $8.5×10^{-8}$ | -0.90 | $6.4×10^{-7}$ |
| 2603 | ENSG00000248161.5 | 1.10 | $8.5×10^{-8}$ | 0.79 | 0.002 |
| 2604 | ENSG00000267248.4 | 1.06 | $8.5×10^{-8}$ | 1.56 | $4.0×10^{-4}$ |
| 2605 | CCDC115 | 0.84 | $8.5×10^{-8}$ | 0.49 | $1.6×10^{-4}$ |
| 2606 | RLIM | -0.88 | $8.5×10^{-8}$ | -0.78 | $1.3×10^{-4}$ |
| 2607 | DNM1P46 | 1.34 | $8.5×10^{-8}$ | 0.76 | $2.6×10^{-5}$ |
| 2608 | MYSM1 | -0.73 | $8.5×10^{-8}$ | -0.54 | 0.004 |
| 2609 | H2AX | 1.10 | $8.6×10^{-8}$ | 0.71 | 0.004 |
| 2610 | PRDM4 | -0.70 | $8.6×10^{-8}$ | -0.51 | $1.2×10^{-5}$ |
| 2611 | TADA2B | 0.51 | $8.7×10^{-8}$ | 0.44 | $2.4×10^{-5}$ |
| 2612 | DNPH1 | 0.83 | $8.7×10^{-8}$ | 0.53 | $7.9×10^{-4}$ |
| 2613 | NBR1 | -0.65 | $8.9×10^{-8}$ | -0.59 | $6.9×10^{-6}$ |
| 2614 | FGR | 2.05 | $8.9×10^{-8}$ | 2.65 | $8.5×10^{-5}$ |
| 2615 | G6PC3 | 0.48 | $9.0×10^{-8}$ | 0.39 | $3.6×10^{-4}$ |
| 2616 | ENSG00000271390.1 | 2.53 | $9.0×10^{-8}$ | 2.01 | 0.008 |
| 2617 | SMAD4 | -0.91 | $9.0×10^{-8}$ | -0.77 | $2.3×10^{-6}$ |
| 2618 | CYP46A1 | 1.84 | $9.0×10^{-8}$ | 1.43 | $1.3×10^{-5}$ |
| 2619 | SC5D | 1.05 | $9.1×10^{-8}$ | 0.60 | $3.3×10^{-7}$ |
| 2620 | DUSP3 | 0.79 | $9.1×10^{-8}$ | 0.94 | $2.0×10^{-8}$ |
| 2621 | ENSG00000286263.1 | 2.66 | $9.2×10^{-8}$ | 3.29 | $2.9×10^{-4}$ |
| 2622 | ENSG00000286389.2 | 1.44 | $9.2×10^{-8}$ | 0.98 | $7.2×10^{-4}$ |
| 2623 | BORA | -1.20 | $9.3×10^{-8}$ | -1.10 | $2.3×10^{-5}$ |
| 2624 | CNIH1 | 0.47 | $9.4×10^{-8}$ | 0.41 | $2.8×10^{-5}$ |
| 2625 | TRAPPC3 | 0.54 | $9.4×10^{-8}$ | 0.54 | $1.7×10^{-4}$ |
| 2626 | HYAL1 | 2.19 | $9.4×10^{-8}$ | 1.82 | $3.3×10^{-5}$ |
| 2627 | TSPAN12 | 1.11 | $9.4×10^{-8}$ | 1.24 | $3.4×10^{-5}$ |
| 2628 | CLDND1 | 1.27 | $9.5×10^{-8}$ | 1.60 | $2.0×10^{-8}$ |
| 2629 | EDIL3-DT | 2.57 | $9.5×10^{-8}$ | 2.86 | 0.002 |
| 2630 | IQCB1 | -1.05 | $9.6×10^{-8}$ | -0.70 | $2.0×10^{-5}$ |
| 2631 | ZNF780A | -0.76 | $9.6×10^{-8}$ | -0.78 | $3.6×10^{-4}$ |
| 2632 | INO80E | 0.56 | $9.6×10^{-8}$ | 0.40 | 0.001 |
| 2633 | ENSG00000289370.1 | 2.05 | $9.6×10^{-8}$ | 1.58 | $5.7×10^{-4}$ |
| 2634 | CCAR1 | -0.46 | $9.6×10^{-8}$ | -0.51 | $2.1×10^{-4}$ |
| 2635 | KRT81 | 2.48 | $9.7×10^{-8}$ | 3.17 | $5.6×10^{-4}$ |
| 2636 | GALNTL6 | 2.69 | $9.7×10^{-8}$ | 3.40 | $1.7×10^{-5}$ |
| 2637 | ENSG00000287561.1 | 2.81 | $9.7×10^{-8}$ | 1.89 | 0.024 |
| 2638 | AOC2 | 1.82 | $9.8×10^{-8}$ | 2.65 | $2.3×10^{-4}$ |
| 2639 | ENSG00000214559.3 | 2.56 | $9.8×10^{-8}$ | 3.00 | $1.8×10^{-4}$ |
| 2640 | ZXDB | 0.56 | $1.0×10^{-7}$ | 0.67 | $1.6×10^{-6}$ |
| 2641 | HMGA2 | -1.94 | $1.0×10^{-7}$ | -1.71 | $8.3×10^{-7}$ |
| 2642 | EFL1 | -0.92 | $1.0×10^{-7}$ | -0.68 | $1.1×10^{-5}$ |
| 2643 | MYORG | 1.24 | $1.0×10^{-7}$ | 0.82 | $3.7×10^{-4}$ |
| 2644 | SETD1B | -0.94 | $1.0×10^{-7}$ | -0.72 | $9.5×10^{-5}$ |
| 2645 | MZF1 | 0.72 | $1.0×10^{-7}$ | 0.89 | $3.9×10^{-6}$ |
| 2646 | ARHGAP6 | -0.60 | $1.0×10^{-7}$ | -0.72 | $4.2×10^{-6}$ |
| 2647 | PIM1 | 0.88 | $1.0×10^{-7}$ | 1.10 | $1.9×10^{-6}$ |

| Rank | Gene identifier | Versus all log2FC | Versus all q value | Versus healthy log2FC | Versus healthy q value |
| --- | --- | --- | --- | --- | --- |
| 2648 | ARPIN-AP3S2 | -0.70 | $1.0×10^{-7}$ | -0.57 | $1.9×10^{-4}$ |
| 2649 | RPP38-DT | 2.62 | $1.0×10^{-7}$ | 4.24 | $2.6×10^{-6}$ |
| 2650 | NIP7 | 0.83 | $1.0×10^{-7}$ | 1.18 | $2.7×10^{-6}$ |
| 2651 | PDCL3 | 0.79 | $1.0×10^{-7}$ | 0.85 | $4.1×10^{-6}$ |
| 2652 | TBK1 | -0.81 | $1.0×10^{-7}$ | -0.59 | $1.4×10^{-4}$ |
| 2653 | ANKRD39 | 0.74 | $1.0×10^{-7}$ | 0.44 | $7.0×10^{-4}$ |
| 2654 | CLPP | 0.49 | $1.0×10^{-7}$ | 0.35 | 0.014 |
| 2655 | EFCAB10 | 2.78 | $1.1×10^{-7}$ | 3.71 | $3.8×10^{-6}$ |
| 2656 | VPS37D | 1.22 | $1.1×10^{-7}$ | 0.71 | $1.1×10^{-4}$ |
| 2657 | WNT5B | -0.85 | $1.1×10^{-7}$ | -1.15 | $2.5×10^{-7}$ |
| 2658 | LINC00484 | 2.52 | $1.1×10^{-7}$ | 2.22 | 0.004 |
| 2659 | FAM104A | -0.39 | $1.1×10^{-7}$ | -0.38 | $6.5×10^{-4}$ |
| 2660 | RPL18A | 0.43 | $1.1×10^{-7}$ | 0.40 | 0.001 |
| 2661 | SYT14 | -1.34 | $1.1×10^{-7}$ | -1.10 | $9.4×10^{-4}$ |
| 2662 | JPX | -0.62 | $1.1×10^{-7}$ | -0.65 | $9.8×10^{-5}$ |
| 2663 | APTR | 0.69 | $1.1×10^{-7}$ | 0.75 | $4.9×10^{-4}$ |
| 2664 | ESYT3 | 0.86 | $1.1×10^{-7}$ | 0.78 | $2.5×10^{-5}$ |
| 2665 | DENND1A | -1.34 | $1.1×10^{-7}$ | -1.11 | $1.2×10^{-6}$ |
| 2666 | ENSG00000188242.4 | 1.09 | $1.1×10^{-7}$ | 0.81 | $6.8×10^{-6}$ |
| 2667 | KDM3A | -1.05 | $1.1×10^{-7}$ | -0.67 | $4.9×10^{-5}$ |
| 2668 | RASIP1 | 1.31 | $1.1×10^{-7}$ | 1.41 | 0.002 |
| 2669 | ENSG00000286650.1 | 2.99 | $1.1×10^{-7}$ | 3.21 | 0.001 |
| 2670 | FZR1 | -0.72 | $1.1×10^{-7}$ | -0.74 | $4.4×10^{-6}$ |
| 2671 | UBE2R2 | -0.65 | $1.1×10^{-7}$ | -0.75 | $1.7×10^{-5}$ |
| 2672 | FAM229B | 1.07 | $1.1×10^{-7}$ | 0.50 | $4.4×10^{-4}$ |
| 2673 | ENSG00000278071.1 | 2.04 | $1.1×10^{-7}$ | 2.43 | $9.8×10^{-4}$ |
| 2674 | HDGF | -0.62 | $1.2×10^{-7}$ | -0.48 | $1.1×10^{-5}$ |
| 2675 | FAM241B | 2.75 | $1.2×10^{-7}$ | 3.76 | $7.2×10^{-5}$ |
| 2676 | PDE6D | -0.62 | $1.2×10^{-7}$ | -0.66 | $3.5×10^{-5}$ |
| 2677 | LINC00997 | 1.40 | $1.2×10^{-7}$ | 0.87 | 0.002 |
| 2678 | ECHDC1 | -0.50 | $1.2×10^{-7}$ | -0.48 | $2.6×10^{-5}$ |
| 2679 | ENSG00000272148.1 | 2.28 | $1.2×10^{-7}$ | 3.18 | $1.6×10^{-4}$ |
| 2680 | MYHAS | 3.21 | $1.2×10^{-7}$ | 3.84 | $7.7×10^{-7}$ |
| 2681 | ENSG00000288919.1 | 2.75 | $1.2×10^{-7}$ | 4.91 | $1.0×10^{-5}$ |
| 2682 | ENSG00000227359.1 | 1.79 | $1.2×10^{-7}$ | 1.70 | $3.6×10^{-4}$ |
| 2683 | KAT2A | 0.88 | $1.2×10^{-7}$ | 0.95 | $1.1×10^{-6}$ |
| 2684 | SIGLEC14 | 3.17 | $1.2×10^{-7}$ | 4.64 | $1.2×10^{-7}$ |
| 2685 | ZNF626 | -0.82 | $1.2×10^{-7}$ | -0.69 | $2.0×10^{-4}$ |
| 2686 | TUT4 | -0.78 | $1.2×10^{-7}$ | -0.92 | $2.7×10^{-5}$ |
| 2687 | ID3 | 1.53 | $1.2×10^{-7}$ | 2.36 | $1.6×10^{-8}$ |
| 2688 | ENOX2 | -0.81 | $1.2×10^{-7}$ | -1.07 | $2.7×10^{-5}$ |
| 2689 | PDCD6 | -0.31 | $1.2×10^{-7}$ | -0.34 | $7.0×10^{-4}$ |
| 2690 | C6ORF120 | 0.61 | $1.2×10^{-7}$ | 0.44 | $2.5×10^{-4}$ |
| 2691 | ENSG00000239467.7 | 1.98 | $1.2×10^{-7}$ | 1.14 | $1.1×10^{-4}$ |
| 2692 | JKAMP | 0.46 | $1.2×10^{-7}$ | 0.57 | $6.0×10^{-6}$ |
| 2693 | NR2C1 | -0.60 | $1.2×10^{-7}$ | -0.66 | $1.6×10^{-4}$ |
| 2694 | ZSCAN1 | 2.57 | $1.2×10^{-7}$ | 2.00 | 0.005 |
| 2695 | ATP6V1FNB | 2.51 | $1.3×10^{-7}$ | 3.54 | 0.027 |
| 2696 | TNKS2 | -0.79 | $1.3×10^{-7}$ | -0.56 | $8.4×10^{-4}$ |
| 2697 | NSMAF | -0.78 | $1.3×10^{-7}$ | -0.91 | $4.3×10^{-6}$ |

| Rank | Gene identifier | Versus all log2FC | Versus all q value | Versus healthy log2FC | Versus healthy q value |
| --- | --- | --- | --- | --- | --- |
| 2698 | ATP5F1B | 0.51 | $1.3×10^{-7}$ | 0.35 | $1.3×10^{-4}$ |
| 2699 | DHRS4L2 | 0.79 | $1.3×10^{-7}$ | 0.44 | 0.002 |
| 2700 | TMEM187 | 1.05 | $1.3×10^{-7}$ | 0.51 | 0.004 |
| 2701 | MRPL47 | -0.74 | $1.3×10^{-7}$ | -0.65 | $1.9×10^{-5}$ |
| 2702 | FYN | -1.07 | $1.3×10^{-7}$ | -0.72 | $8.5×10^{-6}$ |
| 2703 | MRPL34 | 0.83 | $1.3×10^{-7}$ | 0.60 | $5.7×10^{-5}$ |
| 2704 | RN7SL219P | 2.17 | $1.3×10^{-7}$ | 2.58 | $2.1×10^{-4}$ |
| 2705 | BMS1 | -0.79 | $1.3×10^{-7}$ | -0.63 | $7.0×10^{-6}$ |
| 2706 | ENSG00000288663.1 | 1.40 | $1.3×10^{-7}$ | 2.32 | $5.4×10^{-4}$ |
| 2707 | SKOR1 | -2.75 | $1.3×10^{-7}$ | -2.52 | 0.007 |
| 2708 | MUC12-AS1 | 1.43 | $1.3×10^{-7}$ | 1.42 | $3.3×10^{-5}$ |
| 2709 | AFG3L1P | 0.66 | $1.3×10^{-7}$ | 0.80 | $3.4×10^{-5}$ |
| 2710 | MTRES1 | 0.67 | $1.3×10^{-7}$ | 0.33 | 0.011 |
| 2711 | DRAXIN | 2.34 | $1.3×10^{-7}$ | 3.55 | $2.9×10^{-4}$ |
| 2712 | PKN2 | -0.96 | $1.4×10^{-7}$ | -0.84 | $4.2×10^{-5}$ |
| 2713 | TMX2 | 0.57 | $1.4×10^{-7}$ | 0.63 | $2.8×10^{-5}$ |
| 2714 | TTF1 | -0.53 | $1.4×10^{-7}$ | -0.48 | $1.7×10^{-4}$ |
| 2715 | PSMB6 | 0.43 | $1.4×10^{-7}$ | 0.38 | 0.002 |
| 2716 | CT45A11P | 2.54 | $1.4×10^{-7}$ | 2.69 | $6.4×10^{-4}$ |
| 2717 | CDC14B | -1.21 | $1.4×10^{-7}$ | -1.43 | $1.9×10^{-5}$ |
| 2718 | SNORA53 | 2.56 | $1.4×10^{-7}$ | 3.37 | $7.6×10^{-6}$ |
| 2719 | MIER1 | -1.01 | $1.4×10^{-7}$ | -0.78 | $4.3×10^{-6}$ |
| 2720 | MCU | -0.75 | $1.4×10^{-7}$ | -0.95 | $3.5×10^{-6}$ |
| 2721 | EXOC2 | -1.06 | $1.4×10^{-7}$ | -0.90 | $4.4×10^{-5}$ |
| 2722 | LINC01252 | -1.53 | $1.4×10^{-7}$ | -1.16 | 0.005 |
| 2723 | P4HA3 | 0.80 | $1.4×10^{-7}$ | 0.67 | $1.4×10^{-4}$ |
| 2724 | KCNC4 | 0.83 | $1.4×10^{-7}$ | 0.54 | $2.2×10^{-4}$ |
| 2725 | PAPOLA | -0.42 | $1.4×10^{-7}$ | -0.49 | $1.3×10^{-5}$ |
| 2726 | MCRS1 | -0.46 | $1.4×10^{-7}$ | -0.63 | $1.7×10^{-6}$ |
| 2727 | TOGARAM1 | -0.83 | $1.4×10^{-7}$ | -0.66 | $6.8×10^{-4}$ |
| 2728 | RB1CC1 | -0.89 | $1.4×10^{-7}$ | -0.89 | $4.2×10^{-5}$ |
| 2729 | ETV1 | -0.85 | $1.4×10^{-7}$ | -1.01 | $9.3×10^{-7}$ |
| 2730 | SMIM7 | -0.35 | $1.5×10^{-7}$ | -0.37 | $5.2×10^{-5}$ |
| 2731 | MFSD3 | 0.84 | $1.5×10^{-7}$ | 0.51 | $1.8×10^{-4}$ |
| 2732 | VASN | -1.02 | $1.5×10^{-7}$ | -0.79 | $5.1×10^{-8}$ |
| 2733 | LMBR1 | -0.72 | $1.5×10^{-7}$ | -0.85 | $1.4×10^{-5}$ |
| 2734 | DYNLRB1 | 0.51 | $1.5×10^{-7}$ | 0.56 | $4.3×10^{-5}$ |
| 2735 | ENSG00000286431.1 | 2.11 | $1.5×10^{-7}$ | 3.36 | $9.9×10^{-5}$ |
| 2736 | RLF | -0.94 | $1.5×10^{-7}$ | -0.58 | $8.4×10^{-4}$ |
| 2737 | ERAL1 | 0.69 | $1.5×10^{-7}$ | 0.44 | $7.6×10^{-4}$ |
| 2738 | TFAP2A | 0.98 | $1.5×10^{-7}$ | 0.75 | 0.002 |
| 2739 | ENSG00000272037.1 | 2.59 | $1.5×10^{-7}$ | 2.87 | $4.9×10^{-4}$ |
| 2740 | ATP5MJ | 0.52 | $1.5×10^{-7}$ | 0.46 | $3.3×10^{-4}$ |
| 2741 | VPS36 | -0.92 | $1.5×10^{-7}$ | -0.86 | $1.1×10^{-5}$ |
| 2742 | QPCTL | 0.64 | $1.5×10^{-7}$ | 0.93 | $3.1×10^{-6}$ |
| 2743 | LIN7B | 1.31 | $1.5×10^{-7}$ | 0.70 | 0.002 |
| 2744 | CIAO1 | 0.42 | $1.5×10^{-7}$ | 0.36 | $5.6×10^{-4}$ |
| 2745 | CBX4 | 1.35 | $1.6×10^{-7}$ | 1.92 | $7.3×10^{-7}$ |
| 2746 | COPS9 | 0.55 | $1.6×10^{-7}$ | 0.51 | 0.004 |
| 2747 | MTAP | -0.52 | $1.6×10^{-7}$ | -0.50 | $2.7×10^{-4}$ |

| Rank | Gene identifier | Versus all log2FC | Versus all q value | Versus healthy log2FC | Versus healthy q value |
|---|---|---|---|---|---|
| 2748 | ENSG00000288973.1 | 1.06 | $1.6×10^{-7}$ | 1.27 | $5.1×10^{-6}$ |
| 2749 | C17ORF113 | 2.41 | $1.6×10^{-7}$ | 2.07 | $1.2×10^{-4}$ |
| 2750 | INKA2-AS1 | 1.91 | $1.6×10^{-7}$ | 1.47 | $2.6×10^{-4}$ |
| 2751 | UTP20 | -1.16 | $1.6×10^{-7}$ | -1.18 | $5.2×10^{-6}$ |
| 2752 | QPCT | 0.64 | $1.6×10^{-7}$ | 0.35 | $4.3×10^{-4}$ |
| 2753 | ENSG00000224361.1 | 2.82 | $1.6×10^{-7}$ | 3.78 | $1.8×10^{-5}$ |
| 2754 | CBLN2 | 2.89 | $1.6×10^{-7}$ | 2.80 | 0.001 |
| 2755 | BNC2-AS1 | 2.17 | $1.6×10^{-7}$ | 2.09 | 0.002 |
| 2756 | ZSCAN21 | 0.57 | $1.6×10^{-7}$ | 0.57 | 0.002 |
| 2757 | PSMA3-AS1 | -0.68 | $1.6×10^{-7}$ | -0.49 | 0.005 |
| 2758 | THAP9 | 0.83 | $1.6×10^{-7}$ | 1.30 | $2.2×10^{-5}$ |
| 2759 | AZIN1 | -0.66 | $1.6×10^{-7}$ | -0.73 | $1.8×10^{-6}$ |
| 2760 | CZIB | 0.72 | $1.6×10^{-7}$ | 0.48 | $1.5×10^{-5}$ |
| 2761 | TXNL1 | -0.59 | $1.7×10^{-7}$ | -0.60 | $7.9×10^{-6}$ |
| 2762 | HSD17B1 | 0.96 | $1.7×10^{-7}$ | 1.10 | 0.002 |
| 2763 | DNAI3 | 1.67 | $1.7×10^{-7}$ | 0.62 | 0.001 |
| 2764 | MEF2A | -0.62 | $1.7×10^{-7}$ | -0.65 | $7.9×10^{-5}$ |
| 2765 | ZFAND2B | 0.69 | $1.7×10^{-7}$ | 0.36 | 0.006 |
| 2766 | ARHGAP4 | 1.50 | $1.7×10^{-7}$ | 0.86 | 0.03 |
| 2767 | FHAD1 | 1.23 | $1.7×10^{-7}$ | 1.60 | $9.1×10^{-6}$ |
| 2768 | ERCC2 | 0.79 | $1.7×10^{-7}$ | 0.46 | $3.0×10^{-5}$ |
| 2769 | XIST | -0.75 | $1.7×10^{-7}$ | -0.61 | 0.006 |
| 2770 | KLLN | 1.74 | $1.7×10^{-7}$ | 0.90 | $4.7×10^{-4}$ |
| 2771 | RER1 | 0.44 | $1.7×10^{-7}$ | 0.34 | 0.003 |
| 2772 | H2AC17 | 2.50 | $1.7×10^{-7}$ | 3.41 | $5.3×10^{-4}$ |
| 2773 | WDR7 | -0.80 | $1.7×10^{-7}$ | -1.10 | $8.7×10^{-5}$ |
| 2774 | INTS6 | -1.21 | $1.7×10^{-7}$ | -0.72 | $3.7×10^{-5}$ |
| 2775 | CYP2R1 | 0.84 | $1.7×10^{-7}$ | 0.78 | $1.0×10^{-4}$ |
| 2776 | NPAS3 | -1.67 | $1.7×10^{-7}$ | -1.58 | $4.9×10^{-5}$ |
| 2777 | RASAL2 | -1.10 | $1.7×10^{-7}$ | -1.02 | $2.2×10^{-5}$ |
| 2778 | PDGFRA | -1.63 | $1.7×10^{-7}$ | -2.07 | $2.4×10^{-6}$ |
| 2779 | GPR176 | -0.82 | $1.7×10^{-7}$ | -0.54 | $9.0×10^{-6}$ |
| 2780 | ENSG00000233937.8 | 0.98 | $1.7×10^{-7}$ | 0.95 | $2.6×10^{-4}$ |
| 2781 | HINT3 | 0.38 | $1.7×10^{-7}$ | 0.43 | $1.2×10^{-5}$ |
| 2782 | PIGW | 1.23 | $1.7×10^{-7}$ | 1.46 | $5.2×10^{-6}$ |
| 2783 | LYPLA2 | 0.51 | $1.8×10^{-7}$ | 0.40 | $1.8×10^{-4}$ |
| 2784 | ENSG00000289410.1 | 2.21 | $1.8×10^{-7}$ | 3.14 | $1.2×10^{-5}$ |
| 2785 | CENPBD1 | 0.59 | $1.8×10^{-7}$ | 0.40 | 0.001 |
| 2786 | LAMTOR4 | 0.60 | $1.8×10^{-7}$ | 0.57 | $1.5×10^{-4}$ |
| 2787 | RBAK-RBAKDN | 2.70 | $1.8×10^{-7}$ | 4.27 | $2.8×10^{-5}$ |
| 2788 | LSS | -0.88 | $1.8×10^{-7}$ | -1.18 | $1.7×10^{-6}$ |
| 2789 | ENSG00000280206.1 | -1.04 | $1.8×10^{-7}$ | -0.97 | $2.8×10^{-4}$ |
| 2790 | NPY1R | 3.01 | $1.8×10^{-7}$ | 3.60 | $9.5×10^{-5}$ |
| 2791 | TTBK2 | -0.68 | $1.8×10^{-7}$ | -0.52 | 0.023 |
| 2792 | AMBRA1 | -1.17 | $1.8×10^{-7}$ | -0.85 | $8.8×10^{-6}$ |
| 2793 | ENSG00000289190.1 | 2.30 | $1.8×10^{-7}$ | 3.02 | $5.6×10^{-5}$ |
| 2794 | AIFM1P1 | 2.77 | $1.8×10^{-7}$ | 2.45 | 0.008 |
| 2795 | SNX1 | -0.41 | $1.8×10^{-7}$ | -0.40 | 0.003 |
| 2796 | ADSS2 | -0.96 | $1.8×10^{-7}$ | -0.63 | $1.4×10^{-4}$ |
| 2797 | ENSG00000283839.2 | 2.34 | $1.8×10^{-7}$ | 4.03 | $5.5×10^{-6}$ |

| Rank | Gene identifier | Versus all log2FC | Versus all q value | Versus healthy log2FC | Versus healthy q value |
| --- | --- | --- | --- | --- | --- |
| 2798 | MDH2 | 0.49 | $1.9×10^{-7}$ | 0.30 | 0.011 |
| 2799 | NHLH1 | 2.78 | $1.9×10^{-7}$ | 4.44 | $7.3×10^{-4}$ |
| 2800 | MTFR1L | 0.73 | $1.9×10^{-7}$ | 0.49 | $3.2×10^{-6}$ |
| 2801 | WDR37 | -0.89 | $1.9×10^{-7}$ | -1.07 | $2.1×10^{-5}$ |
| 2802 | KDM2B | -0.62 | $1.9×10^{-7}$ | -0.77 | $5.3×10^{-6}$ |
| 2803 | LIPJ | 2.55 | $1.9×10^{-7}$ | 2.78 | 0.001 |
| 2804 | ANKRD13C | -0.91 | $1.9×10^{-7}$ | -1.08 | $1.3×10^{-5}$ |
| 2805 | TMEM191A | 1.02 | $1.9×10^{-7}$ | 0.74 | 0.002 |
| 2806 | RO60 | -0.59 | $1.9×10^{-7}$ | -0.44 | $7.2×10^{-4}$ |
| 2807 | H2AC15 | 2.42 | $1.9×10^{-7}$ | 3.08 | $3.9×10^{-4}$ |
| 2808 | HELZ | -0.65 | $1.9×10^{-7}$ | -0.69 | $6.0×10^{-5}$ |
| 2809 | SLC25A44 | 0.56 | $1.9×10^{-7}$ | 0.80 | $2.3×10^{-7}$ |
| 2810 | ENSG00000272476.1 | 1.42 | $1.9×10^{-7}$ | 2.07 | 0.001 |
| 2811 | EPC1 | -0.94 | $1.9×10^{-7}$ | -0.64 | $1.8×10^{-4}$ |
| 2812 | DTNA | -1.19 | $1.9×10^{-7}$ | -1.00 | $2.6×10^{-4}$ |
| 2813 | DHX36 | -0.82 | $1.9×10^{-7}$ | -0.53 | $1.3×10^{-4}$ |
| 2814 | ENSG00000225173.2 | 2.61 | $1.9×10^{-7}$ | 2.83 | 0.001 |
| 2815 | FBXL20 | -0.64 | $1.9×10^{-7}$ | -0.73 | $4.0×10^{-4}$ |
| 2816 | BTG3-AS1 | 1.10 | $1.9×10^{-7}$ | 1.10 | 0.002 |
| 2817 | CYP2S1 | 1.97 | $1.9×10^{-7}$ | 2.84 | $9.6×10^{-6}$ |
| 2818 | EGFR-AS1 | 2.10 | $2.0×10^{-7}$ | 2.25 | 0.002 |
| 2819 | ARL15 | -0.85 | $2.0×10^{-7}$ | -1.23 | $9.2×10^{-6}$ |
| 2820 | ENSG00000279759.1 | 1.10 | $2.0×10^{-7}$ | 1.35 | $2.3×10^{-5}$ |
| 2821 | SMIM5 | 2.67 | $2.0×10^{-7}$ | 2.99 | $3.1×10^{-4}$ |
| 2822 | AP3B1 | -0.47 | $2.0×10^{-7}$ | -0.62 | $1.5×10^{-6}$ |
| 2823 | BCL2L10 | 2.14 | $2.0×10^{-7}$ | 3.15 | $1.6×10^{-4}$ |
| 2824 | DCXR | 0.84 | $2.0×10^{-7}$ | 0.52 | 0.002 |
| 2825 | TNNC1 | 1.45 | $2.0×10^{-7}$ | 0.86 | 0.009 |
| 2826 | SRPK2 | -0.94 | $2.0×10^{-7}$ | -0.96 | $2.4×10^{-6}$ |
| 2827 | ENSG00000234460.2 | 2.67 | $2.0×10^{-7}$ | 1.87 | 0.005 |
| 2828 | ENSG00000182484.15 | 0.60 | $2.0×10^{-7}$ | 0.78 | $4.1×10^{-6}$ |
| 2829 | PCDH1 | 3.01 | $2.0×10^{-7}$ | 4.25 | $5.1×10^{-5}$ |
| 2830 | CHST6 | 1.86 | $2.0×10^{-7}$ | 1.36 | 0.006 |
| 2831 | HACL1 | -0.86 | $2.0×10^{-7}$ | -0.69 | $5.8×10^{-5}$ |
| 2832 | C6ORF62 | -1.36 | $2.0×10^{-7}$ | -0.92 | $1.2×10^{-6}$ |
| 2833 | ELF2 | -1.07 | $2.0×10^{-7}$ | -1.08 | $3.5×10^{-5}$ |
| 2834 | SCAMP2 | 0.42 | $2.1×10^{-7}$ | 0.48 | $4.0×10^{-4}$ |
| 2835 | ENSG00000289291.1 | 1.83 | $2.1×10^{-7}$ | 3.85 | $1.2×10^{-5}$ |
| 2836 | SPOCD1 | 0.92 | $2.1×10^{-7}$ | 1.03 | $2.5×10^{-6}$ |
| 2837 | USP27X | 0.79 | $2.1×10^{-7}$ | 0.92 | $1.9×10^{-5}$ |
| 2838 | TUBGCP4 | 0.57 | $2.1×10^{-7}$ | 0.43 | $4.4×10^{-5}$ |
| 2839 | ENSG00000289222.1 | 2.79 | $2.1×10^{-7}$ | 3.42 | $1.9×10^{-4}$ |
| 2840 | FGF8 | 2.84 | $2.1×10^{-7}$ | 2.45 | 0.007 |
| 2841 | SIK3 | -0.82 | $2.1×10^{-7}$ | -0.63 | $2.5×10^{-4}$ |
| 2842 | ENSG00000289319.1 | 3.09 | $2.1×10^{-7}$ | 2.27 | 0.014 |
| 2843 | DOK2 | 2.89 | $2.1×10^{-7}$ | 3.11 | 0.004 |
| 2844 | SLC35A3 | -0.69 | $2.1×10^{-7}$ | -0.64 | $5.6×10^{-6}$ |
| 2845 | LINC00460 | 2.87 | $2.1×10^{-7}$ | 2.47 | 0.004 |
| 2846 | ZNF582-DT | 0.79 | $2.2×10^{-7}$ | 0.98 | $1.6×10^{-4}$ |
| 2847 | SMG6 | -0.62 | $2.2×10^{-7}$ | -0.50 | $2.8×10^{-4}$ |

| Rank | Gene identifier | Versus all log2FC | Versus all q value | Versus healthy log2FC | Versus healthy q value |
| --- | --- | --- | --- | --- | --- |
| 2848 | DPY30 | -0.55 | $2.2×10^{-7}$ | -0.69 | $3.3×10^{-5}$ |
| 2849 | LARGE1 | -0.87 | $2.2×10^{-7}$ | -0.63 | $8.4×10^{-4}$ |
| 2850 | UTRN | -1.06 | $2.2×10^{-7}$ | -1.31 | $4.4×10^{-5}$ |
| 2851 | ENSG00000258249.1 | 2.88 | $2.2×10^{-7}$ | 3.89 | $3.3×10^{-6}$ |
| 2852 | FBXL4 | -0.71 | $2.2×10^{-7}$ | -0.89 | $2.0×10^{-5}$ |
| 2853 | CYCS | 1.77 | $2.2×10^{-7}$ | 2.21 | $1.3×10^{-7}$ |
| 2854 | NSUN5 | 0.93 | $2.2×10^{-7}$ | 1.11 | $1.3×10^{-4}$ |
| 2855 | NDUFA5 | 0.68 | $2.2×10^{-7}$ | 0.48 | $1.9×10^{-4}$ |
| 2856 | STIM2-AS1 | 2.45 | $2.2×10^{-7}$ | 2.32 | $1.9×10^{-4}$ |
| 2857 | TESK1 | 0.63 | $2.2×10^{-7}$ | 0.80 | $1.7×10^{-5}$ |
| 2858 | VIRMA | -0.51 | $2.2×10^{-7}$ | -0.69 | $6.1×10^{-5}$ |
| 2859 | ADCY10P1 | 0.92 | $2.2×10^{-7}$ | 1.02 | 0.001 |
| 2860 | ENSG00000288884.1 | -1.25 | $2.3×10^{-7}$ | -0.74 | $7.0×10^{-4}$ |
| 2861 | FOXL2NB | 1.22 | $2.3×10^{-7}$ | 0.82 | $4.9×10^{-7}$ |
| 2862 | MYZAP | 2.52 | $2.3×10^{-7}$ | 1.71 | $3.2×10^{-4}$ |
| 2863 | EARS2 | -0.66 | $2.3×10^{-7}$ | -0.76 | $2.2×10^{-5}$ |
| 2864 | COX6B1 | 0.49 | $2.3×10^{-7}$ | 0.56 | $6.5×10^{-5}$ |
| 2865 | VPS54 | -1.28 | $2.4×10^{-7}$ | -1.15 | $2.6×10^{-5}$ |
| 2866 | GPR146 | 1.17 | $2.4×10^{-7}$ | 1.53 | $1.4×10^{-5}$ |
| 2867 | UBQLN1 | -0.70 | $2.4×10^{-7}$ | -0.56 | $1.4×10^{-4}$ |
| 2868 | ANAPC16 | 0.43 | $2.4×10^{-7}$ | 0.41 | $2.1×10^{-4}$ |
| 2869 | FKBP15 | -0.64 | $2.4×10^{-7}$ | -0.53 | $9.7×10^{-6}$ |
| 2870 | PHOSPHO1 | 2.97 | $2.4×10^{-7}$ | 2.93 | $5.7×10^{-4}$ |
| 2871 | UHRF1BP1L | -0.69 | $2.4×10^{-7}$ | -0.91 | $1.4×10^{-4}$ |
| 2872 | PSMC6 | -0.57 | $2.4×10^{-7}$ | -0.51 | $1.3×10^{-4}$ |
| 2873 | TRMT44 | -0.70 | $2.4×10^{-7}$ | -0.54 | $1.8×10^{-4}$ |
| 2874 | ZNF236 | -0.77 | $2.4×10^{-7}$ | -0.97 | $7.2×10^{-5}$ |
| 2875 | CTU1 | 0.85 | $2.4×10^{-7}$ | 1.07 | $3.9×10^{-4}$ |
| 2876 | SCARF1 | 1.65 | $2.4×10^{-7}$ | 2.30 | $7.2×10^{-6}$ |
| 2877 | ENSG00000285870.1 | 2.77 | $2.4×10^{-7}$ | 2.28 | 0.01 |
| 2878 | ENSG00000275765.6 | 1.20 | $2.4×10^{-7}$ | 0.58 | 0.037 |
| 2879 | NDST2 | -0.46 | $2.4×10^{-7}$ | -0.34 | $9.1×10^{-4}$ |
| 2880 | AXIN1 | -0.61 | $2.5×10^{-7}$ | -0.56 | $5.0×10^{-5}$ |
| 2881 | ENSG00000273015.2 | 1.26 | $2.5×10^{-7}$ | 0.78 | $1.5×10^{-6}$ |
| 2882 | PTTG1 | 0.96 | $2.5×10^{-7}$ | 1.11 | $1.3×10^{-5}$ |
| 2883 | PDE2A | 1.96 | $2.5×10^{-7}$ | 2.79 | $4.0×10^{-5}$ |
| 2884 | ENSG00000263443.1 | 2.67 | $2.5×10^{-7}$ | 2.29 | 0.002 |
| 2885 | ZNF207 | -1.21 | $2.5×10^{-7}$ | -0.76 | $1.1×10^{-4}$ |
| 2886 | ENSG00000260288.5 | 2.48 | $2.5×10^{-7}$ | 2.96 | 0.002 |
| 2887 | DDX3X | -0.97 | $2.5×10^{-7}$ | -0.70 | $2.3×10^{-4}$ |
| 2888 | S100A3 | 1.23 | $2.5×10^{-7}$ | 1.01 | $6.0×10^{-6}$ |
| 2889 | GLRX3 | -0.59 | $2.5×10^{-7}$ | -0.54 | $2.5×10^{-6}$ |
| 2890 | MRFAP1 | 0.49 | $2.5×10^{-7}$ | 0.52 | $5.4×10^{-5}$ |
| 2891 | KLHL24 | -0.89 | $2.5×10^{-7}$ | -0.99 | $1.5×10^{-4}$ |
| 2892 | ZNF264 | -0.86 | $2.5×10^{-7}$ | -0.54 | $6.4×10^{-5}$ |
| 2893 | ERG28 | 1.06 | $2.5×10^{-7}$ | 0.38 | 0.004 |
| 2894 | CDC73 | -1.16 | $2.5×10^{-7}$ | -0.76 | $2.6×10^{-5}$ |
| 2895 | EPHA10 | 3.16 | $2.6×10^{-7}$ | 5.15 | $3.4×10^{-8}$ |
| 2896 | MRPL55 | 0.65 | $2.6×10^{-7}$ | 0.44 | 0.002 |
| 2897 | ENSG00000289592.1 | 2.55 | $2.6×10^{-7}$ | 2.09 | 0.001 |

| Rank | Gene identifier | Versus all log2FC | Versus all q value | Versus healthy log2FC | Versus healthy q value |
|---|---|---|---|---|---|
| 2898 | LSM10 | 0.47 | $2.6×10^{-7}$ | 0.49 | $7.5×10^{-4}$ |
| 2899 | ALDH4A1 | 0.76 | $2.6×10^{-7}$ | 0.50 | $4.6×10^{-4}$ |
| 2900 | PLN | 3.11 | $2.6×10^{-7}$ | 4.40 | $2.0×10^{-6}$ |
| 2901 | ATR | -0.62 | $2.6×10^{-7}$ | -0.59 | $4.7×10^{-4}$ |
| 2902 | MLEC | 0.95 | $2.6×10^{-7}$ | 0.63 | $4.6×10^{-7}$ |
| 2903 | RAB28 | -0.71 | $2.6×10^{-7}$ | -0.61 | $1.7×10^{-4}$ |
| 2904 | RBM26-AS1 | 0.94 | $2.7×10^{-7}$ | 0.91 | 0.001 |
| 2905 | CDC42 | -0.63 | $2.7×10^{-7}$ | -0.80 | $4.9×10^{-6}$ |
| 2906 | TRHDE-AS1 | 2.41 | $2.7×10^{-7}$ | 1.43 | 0.005 |
| 2907 | ENSG00000272217.1 | 2.25 | $2.7×10^{-7}$ | 1.95 | 0.015 |
| 2908 | ELOVL6 | -0.85 | $2.7×10^{-7}$ | -1.12 | $4.6×10^{-6}$ |
| 2909 | NDUFA12 | 0.56 | $2.7×10^{-7}$ | 0.43 | $6.7×10^{-4}$ |
| 2910 | HNRNPA0 | 0.78 | $2.7×10^{-7}$ | 0.63 | $1.4×10^{-5}$ |
| 2911 | GRHL3-AS1 | 2.36 | $2.7×10^{-7}$ | 2.21 | 0.008 |
| 2912 | TMEM165 | -0.82 | $2.7×10^{-7}$ | -0.61 | $1.5×10^{-5}$ |
| 2913 | ENSG00000260657.2 | 2.63 | $2.8×10^{-7}$ | 2.56 | 0.009 |
| 2914 | LRBA | -0.85 | $2.8×10^{-7}$ | -1.21 | $7.8×10^{-6}$ |
| 2915 | ACTRT3 | 0.60 | $2.8×10^{-7}$ | 0.54 | 0.002 |
| 2916 | NEFM | 1.79 | $2.8×10^{-7}$ | 2.63 | $1.8×10^{-5}$ |
| 2917 | PGLS-DT | 1.06 | $2.8×10^{-7}$ | 1.64 | $2.5×10^{-5}$ |
| 2918 | ZNF717 | -0.85 | $2.8×10^{-7}$ | -0.78 | $2.9×10^{-4}$ |
| 2919 | ARHGAP25 | 2.59 | $2.8×10^{-7}$ | 2.96 | $3.6×10^{-5}$ |
| 2920 | GIGYF1 | -0.59 | $2.8×10^{-7}$ | -0.46 | $5.1×10^{-4}$ |
| 2921 | PRDX3 | 0.63 | $2.8×10^{-7}$ | 0.42 | $6.5×10^{-5}$ |
| 2922 | CCDC12 | -0.56 | $2.8×10^{-7}$ | -0.37 | $4.3×10^{-4}$ |
| 2923 | ENSG00000272265.1 | 2.35 | $2.8×10^{-7}$ | 2.83 | $8.0×10^{-5}$ |
| 2924 | WASHC2A | -1.12 | $2.9×10^{-7}$ | -0.70 | $2.5×10^{-5}$ |
| 2925 | C12ORF4 | -0.84 | $2.9×10^{-7}$ | -1.01 | $9.2×10^{-5}$ |
| 2926 | DNAJC13 | -0.75 | $2.9×10^{-7}$ | -1.02 | $1.1×10^{-5}$ |
| 2927 | UBE2S | 1.18 | $2.9×10^{-7}$ | 1.13 | $1.3×10^{-4}$ |
| 2928 | ENSG00000274270.1 | 2.16 | $2.9×10^{-7}$ | 1.80 | 0.002 |
| 2929 | COMMD10 | -0.50 | $2.9×10^{-7}$ | -0.50 | $3.1×10^{-4}$ |
| 2930 | TAF4 | -0.84 | $2.9×10^{-7}$ | -0.90 | $4.1×10^{-5}$ |
| 2931 | WASH8P | 0.69 | $3.0×10^{-7}$ | 0.62 | $5.5×10^{-4}$ |
| 2932 | BRICD5 | 1.22 | $3.0×10^{-7}$ | 1.55 | 0.004 |
| 2933 | KDM3B | -0.84 | $3.0×10^{-7}$ | -0.75 | $3.1×10^{-5}$ |
| 2934 | HEATR1 | -0.91 | $3.0×10^{-7}$ | -0.95 | $7.5×10^{-6}$ |
| 2935 | ELOF1 | 0.63 | $3.0×10^{-7}$ | 0.90 | $2.6×10^{-5}$ |
| 2936 | ARTN | 1.48 | $3.0×10^{-7}$ | 0.88 | $4.2×10^{-4}$ |
| 2937 | PPIAP55 | 2.41 | $3.0×10^{-7}$ | 1.89 | 0.025 |
| 2938 | ENSG00000225555.2 | 2.36 | $3.0×10^{-7}$ | 0.96 | 0.03 |
| 2939 | STARD13 | -1.06 | $3.0×10^{-7}$ | -0.67 | $3.4×10^{-5}$ |
| 2940 | WDR61 | 0.50 | $3.0×10^{-7}$ | 0.50 | $6.1×10^{-5}$ |
| 2941 | TTLL12 | 0.82 | $3.1×10^{-7}$ | 0.48 | $1.1×10^{-4}$ |
| 2942 | LINC01048 | 2.58 | $3.1×10^{-7}$ | 2.62 | $7.8×10^{-4}$ |
| 2943 | UQCC2 | 0.55 | $3.1×10^{-7}$ | 0.49 | $1.3×10^{-5}$ |
| 2944 | RPS12 | 0.42 | $3.1×10^{-7}$ | 0.53 | $3.5×10^{-5}$ |
| 2945 | TCIM | 2.65 | $3.1×10^{-7}$ | 4.46 | $5.2×10^{-5}$ |
| 2946 | TMEM220-AS1 | 1.38 | $3.1×10^{-7}$ | 1.34 | $1.3×10^{-4}$ |
| 2947 | PRKCE | -0.88 | $3.1×10^{-7}$ | -0.96 | $3.6×10^{-5}$ |

| Rank | Gene identifier | Versus all log2FC | Versus all q value | Versus healthy log2FC | Versus healthy q value |
| --- | --- | --- | --- | --- | --- |
| 2948 | ENSG00000243960.1 | 2.76 | $3.1×10^{-7}$ | 5.27 | $5.4×10^{-7}$ |
| 2949 | ANKRD26 | -0.74 | $3.1×10^{-7}$ | -0.79 | $7.0×10^{-5}$ |
| 2950 | ATP1A2 | 2.23 | $3.1×10^{-7}$ | 1.33 | 0.002 |
| 2951 | ANKRD49 | 0.71 | $3.1×10^{-7}$ | 0.91 | $5.5×10^{-6}$ |
| 2952 | RPP25 | 0.79 | $3.1×10^{-7}$ | 0.70 | $6.4×10^{-4}$ |
| 2953 | VWCE | 1.39 | $3.1×10^{-7}$ | 1.06 | $2.6×10^{-5}$ |
| 2954 | ZNF578 | -0.83 | $3.1×10^{-7}$ | -0.66 | 0.002 |
| 2955 | HNRNPA2B1 | -0.62 | $3.1×10^{-7}$ | -0.48 | $2.5×10^{-5}$ |
| 2956 | SCAF4 | -0.63 | $3.1×10^{-7}$ | -0.39 | 0.003 |
| 2957 | RN7SKP296 | 2.44 | $3.1×10^{-7}$ | 2.88 | $2.5×10^{-4}$ |
| 2958 | DEPDC5 | -1.11 | $3.2×10^{-7}$ | -1.21 | $3.6×10^{-5}$ |
| 2959 | LINC00242 | 2.47 | $3.2×10^{-7}$ | 2.04 | $1.2×10^{-4}$ |
| 2960 | FAM222B | -0.80 | $3.2×10^{-7}$ | -0.73 | $1.1×10^{-5}$ |
| 2961 | UBAP2 | -0.88 | $3.2×10^{-7}$ | -0.78 | $1.7×10^{-5}$ |
| 2962 | ENSG00000289285.1 | 2.16 | $3.2×10^{-7}$ | 3.00 | 0.003 |
| 2963 | ABHD14B | 0.87 | $3.2×10^{-7}$ | 0.47 | $4.8×10^{-5}$ |
| 2964 | ENSG00000272447.1 | 0.84 | $3.2×10^{-7}$ | 0.91 | $3.9×10^{-6}$ |
| 2965 | MIPOL1 | -1.10 | $3.2×10^{-7}$ | -1.08 | $4.6×10^{-6}$ |
| 2966 | EEF1AKMT4 | 1.06 | $3.2×10^{-7}$ | 1.28 | $1.1×10^{-4}$ |
| 2967 | RALGPS2 | -1.26 | $3.2×10^{-7}$ | -1.52 | $7.9×10^{-6}$ |
| 2968 | CMTM2 | 2.68 | $3.2×10^{-7}$ | 2.90 | $4.9×10^{-4}$ |
| 2969 | LINC02739 | 2.16 | $3.2×10^{-7}$ | 2.35 | 0.001 |
| 2970 | ISCA1P4 | 2.72 | $3.2×10^{-7}$ | 3.40 | $3.7×10^{-5}$ |
| 2971 | PTPRVP | 2.43 | $3.2×10^{-7}$ | 1.94 | $7.3×10^{-4}$ |
| 2972 | ZNF232 | 0.91 | $3.3×10^{-7}$ | 0.55 | 0.003 |
| 2973 | LINC00601 | 1.83 | $3.3×10^{-7}$ | 1.93 | 0.004 |
| 2974 | TMEM64 | 0.71 | $3.3×10^{-7}$ | 0.68 | $2.0×10^{-6}$ |
| 2975 | POLR1C | 0.83 | $3.3×10^{-7}$ | 0.97 | $1.1×10^{-4}$ |
| 2976 | CYP51A1-AS1 | 2.06 | $3.3×10^{-7}$ | 2.66 | $8.3×10^{-4}$ |
| 2977 | ENSG00000288770.1 | 2.59 | $3.3×10^{-7}$ | 3.11 | $2.9×10^{-4}$ |
| 2978 | C12ORF75 | 0.81 | $3.3×10^{-7}$ | 0.51 | $1.8×10^{-4}$ |
| 2979 | ZNF841 | -1.37 | $3.3×10^{-7}$ | -0.75 | $6.4×10^{-4}$ |
| 2980 | ENSG00000278627.1 | 2.83 | $3.3×10^{-7}$ | 2.86 | $9.1×10^{-4}$ |
| 2981 | MCCC1 | -0.76 | $3.3×10^{-7}$ | -0.89 | $4.1×10^{-6}$ |
| 2982 | UQCR11 | 0.52 | $3.3×10^{-7}$ | 0.53 | $3.6×10^{-4}$ |
| 2983 | ZFPM1 | 0.61 | $3.3×10^{-7}$ | 0.56 | $7.9×10^{-4}$ |
| 2984 | DDI2 | -1.07 | $3.4×10^{-7}$ | -0.70 | 0.001 |
| 2985 | ENSG00000277597.1 | 2.42 | $3.4×10^{-7}$ | 3.87 | $5.0×10^{-5}$ |
| 2986 | PAK2 | -0.62 | $3.4×10^{-7}$ | -0.69 | $5.8×10^{-5}$ |
| 2987 | EPHA2 | 2.26 | $3.4×10^{-7}$ | 2.70 | $1.9×10^{-7}$ |
| 2988 | SNRNP40 | -0.71 | $3.4×10^{-7}$ | -0.76 | $1.7×10^{-5}$ |
| 2989 | TAX1BP1 | -0.62 | $3.4×10^{-7}$ | -0.54 | $1.1×10^{-5}$ |
| 2990 | NOTCH4 | 1.54 | $3.4×10^{-7}$ | 1.63 | $4.7×10^{-5}$ |
| 2991 | ENSG00000261600.1 | 2.26 | $3.4×10^{-7}$ | 2.22 | 0.003 |
| 2992 | KRT32 | 2.90 | $3.4×10^{-7}$ | 3.99 | $1.0×10^{-4}$ |
| 2993 | ST7L | -0.87 | $3.4×10^{-7}$ | -0.56 | $6.0×10^{-5}$ |
| 2994 | RPL35 | 0.40 | $3.5×10^{-7}$ | 0.41 | 0.005 |
| 2995 | TTC28 | -1.68 | $3.5×10^{-7}$ | -1.61 | $1.7×10^{-5}$ |
| 2996 | ANXA7 | -0.46 | $3.5×10^{-7}$ | -0.51 | $1.8×10^{-5}$ |
| 2997 | ATP8A1 | -1.43 | $3.5×10^{-7}$ | -1.55 | $2.8×10^{-5}$ |

| Rank | Gene identifier | Versus all log2FC | Versus all q value | Versus healthy log2FC | Versus healthy q value |
|---|---|---|---|---|---|
| 2998 | FRZB | 1.51 | $3.5×10^{-7}$ | 1.43 | $5.9×10^{-5}$ |
| 2999 | RAC2 | 1.47 | $3.5×10^{-7}$ | 1.02 | $1.5×10^{-5}$ |
| 3000 | TMEM270 | 2.94 | $3.5×10^{-7}$ | 3.75 | $4.8×10^{-5}$ |
| 3001 | TMEM106C | 0.88 | $3.5×10^{-7}$ | 0.42 | $2.2×10^{-4}$ |
| 3002 | ENSG00000272688.1 | 1.77 | $3.5×10^{-7}$ | 1.62 | 0.002 |
| 3003 | SDC1 | 1.32 | $3.6×10^{-7}$ | 1.00 | $6.5×10^{-5}$ |
| 3004 | SLC66A2 | -0.53 | $3.6×10^{-7}$ | -0.61 | $6.6×10^{-6}$ |
| 3005 | TMEM150A | 0.92 | $3.6×10^{-7}$ | 0.47 | $5.7×10^{-5}$ |
| 3006 | ZNF678 | -1.09 | $3.6×10^{-7}$ | -0.91 | 0.002 |
| 3007 | RAF1 | -0.71 | $3.6×10^{-7}$ | -0.75 | $2.9×10^{-6}$ |
| 3008 | IZUMO4 | 1.08 | $3.6×10^{-7}$ | 0.86 | $9.0×10^{-4}$ |
| 3009 | KIF20B | -0.88 | $3.6×10^{-7}$ | -1.06 | $4.2×10^{-6}$ |
| 3010 | COMMD3-BMI1 | 3.38 | $3.6×10^{-7}$ | 5.95 | $1.3×10^{-5}$ |
| 3011 | RXRA | -0.54 | $3.6×10^{-7}$ | -0.67 | $4.7×10^{-6}$ |
| 3012 | ARID2 | -0.93 | $3.7×10^{-7}$ | -1.17 | $1.7×10^{-4}$ |
| 3013 | ENSG00000286435.1 | 2.58 | $3.7×10^{-7}$ | 2.80 | $9.2×10^{-4}$ |
| 3014 | HEYL | 1.42 | $3.7×10^{-7}$ | 1.01 | $3.7×10^{-4}$ |
| 3015 | NFIB | -1.16 | $3.7×10^{-7}$ | -0.92 | 0.001 |
| 3016 | SYCE2 | 1.96 | $3.7×10^{-7}$ | 1.89 | 0.01 |
| 3017 | ENSG00000286445.1 | 2.03 | $3.7×10^{-7}$ | 2.55 | $4.3×10^{-4}$ |
| 3018 | RNF145 | -0.52 | $3.7×10^{-7}$ | -0.44 | 0.004 |
| 3019 | ZNF100 | -1.05 | $3.7×10^{-7}$ | -1.12 | $5.8×10^{-4}$ |
| 3020 | RFX3 | -1.48 | $3.7×10^{-7}$ | -0.99 | $5.7×10^{-5}$ |
| 3021 | ENSG00000254614.2 | 0.93 | $3.7×10^{-7}$ | 0.44 | 0.004 |
| 3022 | KPNA3 | -0.50 | $3.7×10^{-7}$ | -0.61 | $6.4×10^{-5}$ |
| 3023 | PRPF6 | -0.62 | $3.7×10^{-7}$ | -0.75 | $7.6×10^{-8}$ |
| 3024 | ST20 | 0.76 | $3.7×10^{-7}$ | 0.64 | 0.006 |
| 3025 | CITED4 | 0.89 | $3.7×10^{-7}$ | 1.03 | $1.4×10^{-4}$ |
| 3026 | ENSG00000262786.1 | 2.72 | $3.7×10^{-7}$ | 2.93 | $2.8×10^{-5}$ |
| 3027 | HBEGF | 2.46 | $3.7×10^{-7}$ | 3.15 | $2.7×10^{-5}$ |
| 3028 | NDUFA6-DT | 1.45 | $3.7×10^{-7}$ | 0.49 | 0.001 |
| 3029 | ENSG00000289216.1 | 2.71 | $3.7×10^{-7}$ | 2.25 | 0.011 |
| 3030 | PPWD1 | -0.71 | $3.8×10^{-7}$ | -0.87 | $9.9×10^{-5}$ |
| 3031 | RPL41 | 0.51 | $3.8×10^{-7}$ | 0.54 | $1.8×10^{-4}$ |
| 3032 | QSOX2 | 0.84 | $3.8×10^{-7}$ | 1.04 | $2.9×10^{-5}$ |
| 3033 | CSTF3 | -0.88 | $3.8×10^{-7}$ | -0.58 | $4.9×10^{-5}$ |
| 3034 | ENSG00000259436.1 | 2.26 | $3.8×10^{-7}$ | 3.58 | $3.1×10^{-4}$ |
| 3035 | PIK3CA | -0.74 | $3.8×10^{-7}$ | -0.74 | $9.0×10^{-5}$ |
| 3036 | ENSG00000285085.1 | 2.36 | $3.8×10^{-7}$ | 2.55 | $3.4×10^{-4}$ |
| 3037 | PEBP1P2 | 2.75 | $3.9×10^{-7}$ | 3.05 | $4.1×10^{-4}$ |
| 3038 | IGFL2-AS1 | 2.55 | $3.9×10^{-7}$ | 2.56 | 0.008 |
| 3039 | FAT4 | -1.23 | $3.9×10^{-7}$ | -0.89 | $8.7×10^{-4}$ |
| 3040 | PRKCZ-AS1 | 1.94 | $3.9×10^{-7}$ | 2.11 | 0.001 |
| 3041 | ENSG00000263823.1 | 1.45 | $3.9×10^{-7}$ | 2.50 | $5.1×10^{-4}$ |
| 3042 | INTS9 | -1.11 | $3.9×10^{-7}$ | -1.00 | $5.1×10^{-6}$ |
| 3043 | ENSG00000277969.1 | 1.14 | $3.9×10^{-7}$ | 0.57 | 0.009 |
| 3044 | FRA10AC1 | -0.69 | $3.9×10^{-7}$ | -0.93 | $2.2×10^{-6}$ |
| 3045 | DUSP7 | 1.03 | $3.9×10^{-7}$ | 0.80 | $5.2×10^{-4}$ |
| 3046 | HSF1 | -0.37 | $3.9×10^{-7}$ | -0.31 | $2.5×10^{-4}$ |
| 3047 | NDUFB4P11 | 3.01 | $4.0×10^{-7}$ | 3.19 | 0.002 |

| Rank | Gene identifier | Versus all log2FC | Versus all q value | Versus healthy log2FC | Versus healthy q value |
| --- | --- | --- | --- | --- | --- |
| 3048 | AK1 | 1.00 | $4.0×10^{-7}$ | 0.39 | $2.6×10^{-4}$ |
| 3049 | PICALM | -0.77 | $4.0×10^{-7}$ | -0.64 | $2.5×10^{-5}$ |
| 3050 | DIP2B | -1.18 | $4.0×10^{-7}$ | -0.78 | $8.4×10^{-5}$ |
| 3051 | LINC02762 | 1.97 | $4.0×10^{-7}$ | 0.91 | $1.1×10^{-4}$ |
| 3052 | CYTH2 | 0.40 | $4.0×10^{-7}$ | 0.37 | $4.3×10^{-5}$ |
| 3053 | TRAPPC12 | -0.63 | $4.0×10^{-7}$ | -0.69 | $2.1×10^{-5}$ |
| 3054 | ENSG00000285601.1 | 2.93 | $4.1×10^{-7}$ | 4.02 | $5.8×10^{-5}$ |
| 3055 | CCNC | -0.61 | $4.1×10^{-7}$ | -0.53 | $2.4×10^{-5}$ |
| 3056 | FERMT2 | -0.76 | $4.1×10^{-7}$ | -0.70 | $4.6×10^{-5}$ |
| 3057 | PRPF40A | -0.57 | $4.1×10^{-7}$ | -0.40 | $3.6×10^{-4}$ |
| 3058 | ENSG00000255432.1 | 2.36 | $4.1×10^{-7}$ | 2.51 | 0.018 |
| 3059 | RAB29 | 0.64 | $4.1×10^{-7}$ | 0.78 | $8.8×10^{-8}$ |
| 3060 | PIAS4 | -0.77 | $4.1×10^{-7}$ | -0.65 | $6.2×10^{-6}$ |
| 3061 | CALHM3 | 2.28 | $4.1×10^{-7}$ | 1.29 | 0.001 |
| 3062 | ENSG00000260007.3 | 1.18 | $4.1×10^{-7}$ | 1.55 | $4.8×10^{-4}$ |
| 3063 | CORO1C | -0.64 | $4.2×10^{-7}$ | -0.78 | $2.4×10^{-6}$ |
| 3064 | IFI27L2 | 0.67 | $4.2×10^{-7}$ | 0.56 | $1.6×10^{-4}$ |
| 3065 | SMARCA5 | -1.44 | $4.2×10^{-7}$ | -0.98 | $1.9×10^{-5}$ |
| 3066 | CRIM1 | -0.77 | $4.2×10^{-7}$ | -0.44 | $6.0×10^{-5}$ |
| 3067 | ENSG00000272235.1 | 3.23 | $4.2×10^{-7}$ | 4.42 | $9.2×10^{-5}$ |
| 3068 | ERFE | 1.10 | $4.2×10^{-7}$ | 1.22 | 0.002 |
| 3069 | LSM3 | 0.70 | $4.3×10^{-7}$ | 0.37 | 0.012 |
| 3070 | ZNF365 | 2.81 | $4.3×10^{-7}$ | 3.06 | $5.8×10^{-7}$ |
| 3071 | DARS1 | -0.69 | $4.3×10^{-7}$ | -0.50 | $1.7×10^{-6}$ |
| 3072 | CCDC126 | 0.83 | $4.3×10^{-7}$ | 0.35 | 0.019 |
| 3073 | SNHG7 | 0.62 | $4.3×10^{-7}$ | 0.72 | $5.1×10^{-5}$ |
| 3074 | CUTC | -0.97 | $4.3×10^{-7}$ | -1.28 | $8.2×10^{-6}$ |
| 3075 | ZBTB38 | -0.72 | $4.4×10^{-7}$ | -0.63 | $4.3×10^{-5}$ |
| 3076 | COASY | 0.76 | $4.4×10^{-7}$ | 0.86 | $2.5×10^{-5}$ |
| 3077 | ARL6IP1 | 0.63 | $4.4×10^{-7}$ | 0.79 | $5.4×10^{-6}$ |
| 3078 | NSUN6 | -0.81 | $4.4×10^{-7}$ | -0.52 | 0.006 |
| 3079 | DNAJC18 | 0.89 | $4.4×10^{-7}$ | 0.77 | $1.1×10^{-5}$ |
| 3080 | TMEM161B | -1.01 | $4.4×10^{-7}$ | -0.71 | $1.2×10^{-4}$ |
| 3081 | RCBTB2 | 0.87 | $4.5×10^{-7}$ | 1.11 | $4.4×10^{-8}$ |
| 3082 | KRT18P55 | 2.66 | $4.5×10^{-7}$ | 2.34 | $8.6×10^{-4}$ |
| 3083 | ZNF451 | -0.67 | $4.5×10^{-7}$ | -0.51 | 0.002 |
| 3084 | EFHD2 | 0.52 | $4.5×10^{-7}$ | 0.66 | $1.7×10^{-4}$ |
| 3085 | PRKD1 | -1.51 | $4.5×10^{-7}$ | -1.28 | $3.5×10^{-6}$ |
| 3086 | SPTB | 3.06 | $4.6×10^{-7}$ | 4.31 | $2.1×10^{-5}$ |
| 3087 | C5AR1 | 2.47 | $4.6×10^{-7}$ | 3.97 | $3.7×10^{-4}$ |
| 3088 | BAZ1B | -0.53 | $4.6×10^{-7}$ | -0.58 | $2.4×10^{-4}$ |
| 3089 | PLEKHA5 | -0.93 | $4.6×10^{-7}$ | -1.21 | $1.2×10^{-5}$ |
| 3090 | FEM1C | -0.75 | $4.7×10^{-7}$ | -0.51 | $2.2×10^{-4}$ |
| 3091 | PDHX | -0.64 | $4.7×10^{-7}$ | -0.47 | $8.3×10^{-4}$ |
| 3092 | MRTFA | -0.72 | $4.7×10^{-7}$ | -0.48 | $2.6×10^{-4}$ |
| 3093 | SREBF2-AS1 | 2.25 | $4.7×10^{-7}$ | 2.46 | $4.2×10^{-4}$ |
| 3094 | CSNK2A2 | -0.49 | $4.7×10^{-7}$ | -0.39 | $1.4×10^{-4}$ |
| 3095 | PHF20L1 | -0.64 | $4.7×10^{-7}$ | -0.74 | $1.1×10^{-4}$ |
| 3096 | FRS3 | 0.81 | $4.7×10^{-7}$ | 0.50 | 0.004 |
| 3097 | ANKEF1 | 1.00 | $4.8×10^{-7}$ | 1.01 | $1.9×10^{-6}$ |

| Rank | Gene identifier | Versus all log2FC | Versus all q value | Versus healthy log2FC | Versus healthy q value |
|---|---|---|---|---|---|
| 3098 | ENSG00000238122.1 | 2.17 | $4.8×10^{-7}$ | 2.80 | $7.0×10^{-5}$ |
| 3099 | TMEM243 | -0.55 | $4.8×10^{-7}$ | -0.65 | $6.6×10^{-6}$ |
| 3100 | NIPA1 | 0.64 | $4.8×10^{-7}$ | 0.53 | $1.3×10^{-5}$ |
| 3101 | TNRC6A | -0.72 | $4.8×10^{-7}$ | -0.69 | $2.4×10^{-4}$ |
| 3102 | INTS2 | -0.70 | $4.8×10^{-7}$ | -0.74 | $4.5×10^{-5}$ |
| 3103 | FAM86HP | 1.11 | $4.8×10^{-7}$ | 1.30 | $4.7×10^{-6}$ |
| 3104 | ENSG00000273257.2 | 2.82 | $4.8×10^{-7}$ | 2.55 | 0.001 |
| 3105 | ENSG00000289535.1 | 2.69 | $4.8×10^{-7}$ | 1.53 | 0.003 |
| 3106 | PINX1-DT | 2.71 | $4.8×10^{-7}$ | 3.44 | $7.0×10^{-4}$ |
| 3107 | ENSG00000213386.3 | 3.18 | $4.8×10^{-7}$ | 4.24 | $2.1×10^{-5}$ |
| 3108 | GTF3C1 | -0.84 | $4.8×10^{-7}$ | -1.13 | $1.8×10^{-6}$ |
| 3109 | OVGP1 | 1.08 | $4.8×10^{-7}$ | 1.58 | $1.2×10^{-4}$ |
| 3110 | DHX29 | -0.44 | $4.8×10^{-7}$ | -0.57 | $2.6×10^{-5}$ |
| 3111 | YRDC | 1.44 | $4.9×10^{-7}$ | 1.87 | $5.9×10^{-6}$ |
| 3112 | GFOD2 | 0.47 | $4.9×10^{-7}$ | 0.37 | $2.6×10^{-4}$ |
| 3113 | KIAA1586 | -0.73 | $4.9×10^{-7}$ | -0.85 | $7.8×10^{-4}$ |
| 3114 | LRRC47 | 0.44 | $4.9×10^{-7}$ | 0.49 | $6.4×10^{-4}$ |
| 3115 | PRELID3B | 0.57 | $4.9×10^{-7}$ | 0.69 | $3.1×10^{-6}$ |
| 3116 | ENSG00000225938.2 | 2.62 | $4.9×10^{-7}$ | 2.61 | 0.001 |
| 3117 | DISP2 | 1.27 | $4.9×10^{-7}$ | 1.62 | $1.2×10^{-5}$ |
| 3118 | UGT2B7 | 2.02 | $4.9×10^{-7}$ | 2.28 | 0.004 |
| 3119 | PCF11-AS1 | 1.98 | $5.0×10^{-7}$ | 2.54 | $2.5×10^{-4}$ |
| 3120 | FBXO36 | -1.23 | $5.0×10^{-7}$ | -1.57 | $4.3×10^{-6}$ |
| 3121 | ZNF610 | -0.99 | $5.0×10^{-7}$ | -0.52 | 0.079 |
| 3122 | COX11 | 0.68 | $5.0×10^{-7}$ | 0.41 | $6.0×10^{-5}$ |
| 3123 | ORMDL1 | 0.52 | $5.0×10^{-7}$ | 0.78 | $1.9×10^{-7}$ |
| 3124 | DLEU2L | 1.86 | $5.0×10^{-7}$ | 1.79 | $2.2×10^{-4}$ |
| 3125 | JOSD2 | 1.01 | $5.0×10^{-7}$ | 0.60 | 0.002 |
| 3126 | CSKMT | 0.76 | $5.0×10^{-7}$ | 0.64 | 0.004 |
| 3127 | ENDOG | 0.97 | $5.0×10^{-7}$ | 0.59 | 0.001 |
| 3128 | MATR3 | -0.50 | $5.0×10^{-7}$ | -0.60 | $4.3×10^{-6}$ |
| 3129 | TAGLN2 | 0.43 | $5.0×10^{-7}$ | 0.40 | $7.7×10^{-5}$ |
| 3130 | ZNF493 | -1.14 | $5.1×10^{-7}$ | -0.94 | $1.5×10^{-4}$ |
| 3131 | PTPRK | -1.11 | $5.1×10^{-7}$ | -1.03 | $4.9×10^{-7}$ |
| 3132 | C1QTNF4 | 2.56 | $5.1×10^{-7}$ | 3.02 | $3.8×10^{-5}$ |
| 3133 | OR7E102P | 2.58 | $5.1×10^{-7}$ | 2.42 | 0.002 |
| 3134 | CEP295 | -1.19 | $5.1×10^{-7}$ | -1.45 | $1.7×10^{-5}$ |
| 3135 | SLC25A15 | 1.08 | $5.1×10^{-7}$ | 0.78 | $7.6×10^{-6}$ |
| 3136 | ENSG00000235888.4 | 2.14 | $5.1×10^{-7}$ | 3.40 | $2.4×10^{-4}$ |
| 3137 | FCHO2 | -0.76 | $5.1×10^{-7}$ | -0.80 | $1.1×10^{-4}$ |
| 3138 | ACAD10 | -0.89 | $5.1×10^{-7}$ | -1.09 | $4.8×10^{-6}$ |
| 3139 | HOTAIRM1 | 1.01 | $5.1×10^{-7}$ | 1.48 | $1.6×10^{-6}$ |
| 3140 | ENSG00000284430.1 | 2.83 | $5.1×10^{-7}$ | 3.44 | $3.1×10^{-4}$ |
| 3141 | TEX22 | 1.45 | $5.2×10^{-7}$ | 1.04 | 0.007 |
| 3142 | SNRPD2 | 0.57 | $5.2×10^{-7}$ | 0.45 | $4.5×10^{-4}$ |
| 3143 | ENSG00000267898.1 | 2.70 | $5.2×10^{-7}$ | 3.86 | $2.8×10^{-4}$ |
| 3144 | SCLY | 0.90 | $5.2×10^{-7}$ | 0.97 | $1.3×10^{-5}$ |
| 3145 | DNM2 | -0.61 | $5.2×10^{-7}$ | -0.55 | $1.4×10^{-5}$ |
| 3146 | COMMD9 | 0.44 | $5.2×10^{-7}$ | 0.29 | 0.008 |
| 3147 | PEBP1 | 0.56 | $5.3×10^{-7}$ | 0.45 | $3.0×10^{-5}$ |

| Rank | Gene identifier | Versus all log2FC | Versus all q value | Versus healthy log2FC | Versus healthy q value |
| --- | --- | --- | --- | --- | --- |
| 3148 | BNIPL | 2.09 | $5.3×10^{-7}$ | 2.15 | 0.005 |
| 3149 | SRSF8 | 1.09 | $5.3×10^{-7}$ | 0.56 | $2.0×10^{-5}$ |
| 3150 | SNX29 | -1.19 | $5.3×10^{-7}$ | -1.67 | $9.4×10^{-6}$ |
| 3151 | ACADM | -0.43 | $5.4×10^{-7}$ | -0.43 | 0.001 |
| 3152 | RGPD8 | -0.76 | $5.4×10^{-7}$ | -0.75 | $4.1×10^{-4}$ |
| 3153 | ENSG00000279865.1 | 1.33 | $5.4×10^{-7}$ | 1.31 | 0.003 |
| 3154 | ENSG00000284431.1 | 2.69 | $5.4×10^{-7}$ | 3.25 | 0.003 |
| 3155 | VTA1 | -0.66 | $5.4×10^{-7}$ | -0.45 | $1.9×10^{-5}$ |
| 3156 | RNF25 | 0.76 | $5.4×10^{-7}$ | 0.99 | $3.2×10^{-5}$ |
| 3157 | TOP3A | -0.53 | $5.4×10^{-7}$ | -0.32 | 0.004 |
| 3158 | ENSG00000272779.1 | 0.55 | $5.4×10^{-7}$ | 0.55 | 0.003 |
| 3159 | WASHC4 | -1.40 | $5.4×10^{-7}$ | -1.00 | $5.7×10^{-5}$ |
| 3160 | RBM39 | -0.81 | $5.4×10^{-7}$ | -0.72 | $1.7×10^{-5}$ |
| 3161 | ACSF3 | -0.69 | $5.4×10^{-7}$ | -0.70 | $2.3×10^{-6}$ |
| 3162 | RPL7L1 | 0.73 | $5.4×10^{-7}$ | 0.80 | $1.8×10^{-7}$ |
| 3163 | PSMD5 | -0.36 | $5.4×10^{-7}$ | -0.34 | 0.003 |
| 3164 | ENSG00000236528.2 | 2.37 | $5.5×10^{-7}$ | 2.50 | 0.003 |
| 3165 | BMP2K-DT | 2.80 | $5.5×10^{-7}$ | 3.82 | $5.4×10^{-5}$ |
| 3166 | ENSG00000227748.2 | 1.90 | $5.5×10^{-7}$ | 1.68 | 0.008 |
| 3167 | ENSG00000188223.9 | 3.11 | $5.5×10^{-7}$ | 4.22 | 0.001 |
| 3168 | LINC01426 | 1.39 | $5.5×10^{-7}$ | 1.84 | $9.1×10^{-5}$ |
| 3169 | PCNX2 | -0.82 | $5.6×10^{-7}$ | -0.97 | $2.2×10^{-6}$ |
| 3170 | ZNF141 | -1.23 | $5.6×10^{-7}$ | -0.86 | 0.001 |
| 3171 | UBTD2 | -0.45 | $5.7×10^{-7}$ | -0.59 | $1.1×10^{-5}$ |
| 3172 | NATD1 | 0.67 | $5.7×10^{-7}$ | 0.57 | $7.4×10^{-6}$ |
| 3173 | HNRNPR | -0.48 | $5.7×10^{-7}$ | -0.46 | $3.6×10^{-5}$ |
| 3174 | DMKN | 0.96 | $5.7×10^{-7}$ | 0.86 | $2.3×10^{-6}$ |
| 3175 | ATRX | -0.67 | $5.7×10^{-7}$ | -0.93 | $9.0×10^{-6}$ |
| 3176 | TERF2IP | 0.56 | $5.7×10^{-7}$ | 0.57 | $2.3×10^{-5}$ |
| 3177 | KLF16 | 0.60 | $5.7×10^{-7}$ | 0.77 | $1.6×10^{-5}$ |
| 3178 | CSNK1G1 | -0.99 | $5.8×10^{-7}$ | -0.64 | $1.3×10^{-4}$ |
| 3179 | NR0B1 | 2.25 | $5.8×10^{-7}$ | 1.44 | $3.8×10^{-5}$ |
| 3180 | DPEP1 | 2.53 | $5.9×10^{-7}$ | 2.57 | $2.9×10^{-4}$ |
| 3181 | VPS13C-DT | 2.59 | $5.9×10^{-7}$ | 2.66 | 0.003 |
| 3182 | ENSG00000270720.1 | 2.70 | $5.9×10^{-7}$ | 3.18 | $8.8×10^{-4}$ |
| 3183 | FBXO22 | 0.61 | $5.9×10^{-7}$ | 0.34 | $7.9×10^{-4}$ |
| 3184 | TMEM147 | 0.52 | $5.9×10^{-7}$ | 0.52 | $1.5×10^{-4}$ |
| 3185 | CAMTA1-DT | 2.56 | $5.9×10^{-7}$ | 4.04 | $7.3×10^{-7}$ |
| 3186 | USP47 | -0.51 | $5.9×10^{-7}$ | -0.61 | $1.3×10^{-4}$ |
| 3187 | ING2 | 0.55 | $6.0×10^{-7}$ | 0.47 | $7.4×10^{-4}$ |
| 3188 | ENSG00000287115.2 | 1.32 | $6.0×10^{-7}$ | 0.93 | $3.0×10^{-4}$ |
| 3189 | PJA2 | -0.75 | $6.0×10^{-7}$ | -0.99 | $4.3×10^{-5}$ |
| 3190 | MT-ND3 | 0.78 | $6.1×10^{-7}$ | 0.78 | $4.0×10^{-6}$ |
| 3191 | CDK16 | 0.38 | $6.1×10^{-7}$ | 0.31 | 0.002 |
| 3192 | FOXC1 | 0.98 | $6.1×10^{-7}$ | 1.53 | $3.3×10^{-7}$ |
| 3193 | NDEL1 | -0.42 | $6.1×10^{-7}$ | -0.38 | $8.0×10^{-4}$ |
| 3194 | ENSG00000284600.1 | 2.33 | $6.1×10^{-7}$ | 0.94 | 0.017 |
| 3195 | CLPTM1L | 0.52 | $6.1×10^{-7}$ | 0.62 | $7.8×10^{-6}$ |
| 3196 | SCART1 | -1.19 | $6.1×10^{-7}$ | -1.01 | 0.013 |
| 3197 | LINC01273 | 1.72 | $6.2×10^{-7}$ | 2.32 | $1.2×10^{-5}$ |

| Rank | Gene identifier | Versus all log2FC | Versus all q value | Versus healthy log2FC | Versus healthy q value |
| --- | --- | --- | --- | --- | --- |
| 3198 | HIF1A | -1.21 | $6.3×10^{-7}$ | -0.66 | $1.5×10^{-4}$ |
| 3199 | ENSG00000224097.5 | 2.42 | $6.3×10^{-7}$ | 2.93 | $2.1×10^{-4}$ |
| 3200 | ENSG00000249406.3 | 1.55 | $6.4×10^{-7}$ | 1.06 | 0.048 |
| 3201 | EPDR1 | 0.64 | $6.4×10^{-7}$ | 0.47 | $9.9×10^{-5}$ |
| 3202 | ERVK9-11 | 1.12 | $6.4×10^{-7}$ | 1.28 | $6.6×10^{-4}$ |
| 3203 | PTGDR | 2.90 | $6.5×10^{-7}$ | 4.07 | $5.5×10^{-6}$ |
| 3204 | BIN3 | -0.73 | $6.5×10^{-7}$ | -0.58 | $2.4×10^{-5}$ |
| 3205 | MFN2 | 0.52 | $6.5×10^{-7}$ | 0.49 | $2.5×10^{-5}$ |
| 3206 | NDUFAB1 | 0.43 | $6.6×10^{-7}$ | 0.39 | 0.004 |
| 3207 | ENSG00000261096.1 | 2.63 | $6.6×10^{-7}$ | 2.63 | 0.009 |
| 3208 | CD2AP | -1.01 | $6.6×10^{-7}$ | -0.82 | $1.2×10^{-5}$ |
| 3209 | ENSG00000288871.1 | 2.62 | $6.6×10^{-7}$ | 4.17 | $1.9×10^{-7}$ |
| 3210 | TSEN54 | 0.71 | $6.7×10^{-7}$ | 0.75 | $6.4×10^{-4}$ |
| 3211 | SNX2 | -0.58 | $6.7×10^{-7}$ | -0.60 | $8.3×10^{-5}$ |
| 3212 | PITHD1 | 0.88 | $6.8×10^{-7}$ | 0.44 | $1.4×10^{-4}$ |
| 3213 | LCOR | -0.83 | $6.8×10^{-7}$ | -0.61 | 0.001 |
| 3214 | ARHGEF37 | 1.19 | $6.8×10^{-7}$ | 1.32 | $6.1×10^{-6}$ |
| 3215 | MIA3 | -0.75 | $6.8×10^{-7}$ | -0.42 | 0.004 |
| 3216 | KCNQ5 | -1.66 | $6.9×10^{-7}$ | -1.39 | $2.9×10^{-6}$ |
| 3217 | LINC01415 | 2.10 | $6.9×10^{-7}$ | 3.38 | $1.9×10^{-4}$ |
| 3218 | VSIG1 | 2.27 | $6.9×10^{-7}$ | 2.15 | 0.001 |
| 3219 | LUZP1 | -0.47 | $7.0×10^{-7}$ | -0.45 | $9.7×10^{-4}$ |
| 3220 | ZNF428 | 0.79 | $7.0×10^{-7}$ | 0.43 | $5.4×10^{-4}$ |
| 3221 | CCDC34 | 0.77 | $7.0×10^{-7}$ | 0.40 | 0.005 |
| 3222 | RAET1K | 2.69 | $7.0×10^{-7}$ | 2.81 | $6.6×10^{-4}$ |
| 3223 | NDUFV2 | -0.62 | $7.0×10^{-7}$ | -0.48 | $7.0×10^{-4}$ |
| 3224 | EMC3-AS1 | 0.91 | $7.0×10^{-7}$ | 0.92 | 0.006 |
| 3225 | MXRA7 | 0.46 | $7.0×10^{-7}$ | 0.41 | $3.8×10^{-5}$ |
| 3226 | ENSG00000254837.2 | 1.46 | $7.0×10^{-7}$ | 0.97 | $4.7×10^{-4}$ |
| 3227 | ROBO3 | 0.79 | $7.0×10^{-7}$ | 1.04 | $6.6×10^{-6}$ |
| 3228 | SEC24A | -1.17 | $7.1×10^{-7}$ | -0.81 | $2.9×10^{-5}$ |
| 3229 | CKLF-CMTM1 | 1.42 | $7.1×10^{-7}$ | 1.08 | 0.003 |
| 3230 | H4C9 | 2.56 | $7.1×10^{-7}$ | 1.50 | 0.04 |
| 3231 | FOXO3 | -0.78 | $7.1×10^{-7}$ | -0.49 | $5.6×10^{-4}$ |
| 3232 | ENSG00000243777.1 | 2.34 | $7.1×10^{-7}$ | 2.58 | $5.1×10^{-4}$ |
| 3233 | DPM2 | 0.45 | $7.1×10^{-7}$ | 0.55 | $4.8×10^{-5}$ |
| 3234 | SCHIP1 | 1.86 | $7.1×10^{-7}$ | 1.98 | $7.9×10^{-5}$ |
| 3235 | STX4 | -0.68 | $7.1×10^{-7}$ | -0.63 | $1.1×10^{-6}$ |
| 3236 | ENSG00000254777.5 | 2.55 | $7.2×10^{-7}$ | 2.21 | 0.011 |
| 3237 | ENSG00000228528.2 | 2.36 | $7.2×10^{-7}$ | 2.46 | 0.003 |
| 3238 | PUDP | -0.44 | $7.2×10^{-7}$ | -0.45 | $1.8×10^{-4}$ |
| 3239 | NT5E | -1.40 | $7.2×10^{-7}$ | -0.79 | $7.3×10^{-7}$ |
| 3240 | LINC02827 | 2.49 | $7.3×10^{-7}$ | 2.93 | $8.7×10^{-5}$ |
| 3241 | PRC1-AS1 | 2.18 | $7.3×10^{-7}$ | 2.73 | $3.5×10^{-4}$ |
| 3242 | ARMCX6 | 0.42 | $7.3×10^{-7}$ | 0.45 | 0.001 |
| 3243 | CDH4 | -0.89 | $7.4×10^{-7}$ | -0.95 | $1.9×10^{-5}$ |
| 3244 | SUPT16H | 0.39 | $7.4×10^{-7}$ | 0.27 | $8.4×10^{-4}$ |
| 3245 | RUNX1T1 | -0.97 | $7.4×10^{-7}$ | -1.22 | $1.9×10^{-6}$ |
| 3246 | UQCRH | 0.49 | $7.4×10^{-7}$ | 0.44 | $2.4×10^{-4}$ |
| 3247 | DENR | -0.74 | $7.4×10^{-7}$ | -0.67 | $3.7×10^{-5}$ |

| Rank | Gene identifier | Versus all log2FC | Versus all q value | Versus healthy log2FC | Versus healthy q value |
| --- | --- | --- | --- | --- | --- |
| 3248 | MTREX | -0.95 | $7.4×10^{-7}$ | -1.06 | $2.1×10^{-5}$ |
| 3249 | PART1 | 2.35 | $7.4×10^{-7}$ | 3.24 | $8.6×10^{-4}$ |
| 3250 | PJA1 | 0.58 | $7.4×10^{-7}$ | 0.46 | $2.7×10^{-4}$ |
| 3251 | KATNBL1 | -0.81 | $7.4×10^{-7}$ | -0.73 | 0.001 |
| 3252 | PLEKHG3 | 1.34 | $7.5×10^{-7}$ | 1.45 | $8.1×10^{-7}$ |
| 3253 | ENSG00000284770.2 | -0.86 | $7.5×10^{-7}$ | -1.23 | $2.5×10^{-7}$ |
| 3254 | AP1S3 | 1.19 | $7.5×10^{-7}$ | 1.40 | $2.5×10^{-6}$ |
| 3255 | SMAD2 | -0.42 | $7.5×10^{-7}$ | -0.54 | $6.1×10^{-6}$ |
| 3256 | ENSG00000289302.1 | 2.13 | $7.5×10^{-7}$ | 2.00 | 0.027 |
| 3257 | LSM12 | -0.40 | $7.5×10^{-7}$ | -0.35 | $4.6×10^{-4}$ |
| 3258 | ZXDA | 0.62 | $7.5×10^{-7}$ | 0.57 | $8.8×10^{-4}$ |
| 3259 | ANKRD13A | -0.71 | $7.5×10^{-7}$ | -0.75 | $3.7×10^{-4}$ |
| 3260 | SIVA1 | 0.52 | $7.6×10^{-7}$ | 0.48 | 0.001 |
| 3261 | NUP54 | -0.47 | $7.6×10^{-7}$ | -0.45 | $3.3×10^{-5}$ |
| 3262 | AP4E1 | -0.74 | $7.6×10^{-7}$ | -0.39 | 0.03 |
| 3263 | SNN | 0.68 | $7.6×10^{-7}$ | 0.78 | $5.1×10^{-6}$ |
| 3264 | ENSG00000266401.3 | 3.00 | $7.6×10^{-7}$ | 4.68 | $1.4×10^{-6}$ |
| 3265 | POP7 | 0.69 | $7.6×10^{-7}$ | 0.43 | 0.015 |
| 3266 | HMCN2 | 2.51 | $7.7×10^{-7}$ | 4.00 | $9.1×10^{-5}$ |
| 3267 | LNCAROD | 3.08 | $7.7×10^{-7}$ | 4.36 | $3.9×10^{-6}$ |
| 3268 | SMURF1 | -0.86 | $7.7×10^{-7}$ | -0.43 | $6.4×10^{-4}$ |
| 3269 | ENSG00000288473.1 | 2.83 | $7.7×10^{-7}$ | 3.64 | $7.2×10^{-4}$ |
| 3270 | DYNC1I1 | 1.20 | $7.7×10^{-7}$ | 0.77 | 0.001 |
| 3271 | ENSG00000272449.2 | 1.54 | $7.7×10^{-7}$ | 1.97 | $2.5×10^{-5}$ |
| 3272 | TMCC2 | 1.30 | $7.7×10^{-7}$ | 0.47 | 0.001 |
| 3273 | UBN2 | -1.01 | $7.7×10^{-7}$ | -0.50 | 0.014 |
| 3274 | ARL2 | 0.55 | $7.7×10^{-7}$ | 0.41 | $5.0×10^{-4}$ |
| 3275 | OFD1 | -0.62 | $7.8×10^{-7}$ | -0.53 | $9.9×10^{-4}$ |
| 3276 | TRIM28 | 0.51 | $7.8×10^{-7}$ | 0.37 | $7.1×10^{-4}$ |
| 3277 | DNMT3L-AS1 | 1.93 | $7.8×10^{-7}$ | 2.25 | $8.2×10^{-4}$ |
| 3278 | RAD51-AS1 | 0.95 | $7.9×10^{-7}$ | 1.30 | $1.4×10^{-5}$ |
| 3279 | C7ORF61 | 1.83 | $7.9×10^{-7}$ | 2.15 | $1.4×10^{-4}$ |
| 3280 | LARP7 | -0.98 | $8.0×10^{-7}$ | -0.75 | $2.5×10^{-5}$ |
| 3281 | FRY-AS1 | 2.64 | $8.0×10^{-7}$ | 3.59 | $5.1×10^{-7}$ |
| 3282 | PDRG1 | 0.62 | $8.0×10^{-7}$ | 0.83 | $5.9×10^{-5}$ |
| 3283 | NHS | -1.44 | $8.0×10^{-7}$ | -0.81 | 0.002 |
| 3284 | LINC00877 | 2.06 | $8.1×10^{-7}$ | 2.26 | $1.6×10^{-6}$ |
| 3285 | MAGI1 | -1.00 | $8.1×10^{-7}$ | -1.29 | $8.0×10^{-6}$ |
| 3286 | MHENCR | 1.01 | $8.1×10^{-7}$ | 0.88 | $6.0×10^{-6}$ |
| 3287 | EGFR | -1.04 | $8.1×10^{-7}$ | -1.10 | $1.1×10^{-5}$ |
| 3288 | UNC13D | 1.62 | $8.1×10^{-7}$ | 2.21 | $2.5×10^{-4}$ |
| 3289 | IER3 | 2.32 | $8.1×10^{-7}$ | 3.63 | $3.0×10^{-6}$ |
| 3290 | ENSG00000233977.1 | 2.37 | $8.1×10^{-7}$ | 2.15 | 0.016 |
| 3291 | ZNF117 | -1.09 | $8.2×10^{-7}$ | -0.85 | $6.2×10^{-4}$ |
| 3292 | POLR3K | 0.63 | $8.3×10^{-7}$ | 0.79 | $2.3×10^{-4}$ |
| 3293 | BARD1 | -1.41 | $8.3×10^{-7}$ | -1.42 | $1.0×10^{-4}$ |
| 3294 | ZNF827 | -0.82 | $8.3×10^{-7}$ | -0.86 | $4.6×10^{-4}$ |
| 3295 | BNIP1 | 0.63 | $8.4×10^{-7}$ | 0.65 | $8.8×10^{-4}$ |
| 3296 | CCDC168 | 2.16 | $8.5×10^{-7}$ | 2.81 | 0.002 |
| 3297 | RABGEF1 | -0.89 | $8.5×10^{-7}$ | -0.80 | $4.9×10^{-6}$ |

| Rank | Gene identifier | Versus all log2FC | Versus all q value | Versus healthy log2FC | Versus healthy q value |
| --- | --- | --- | --- | --- | --- |
| 3298 | ARRDC1-AS1 | 0.51 | $8.5×10^{-7}$ | 0.48 | 0.001 |
| 3299 | AJUBA | 1.21 | $8.6×10^{-7}$ | 1.16 | $3.4×10^{-8}$ |
| 3300 | LINC00899 | 0.88 | $8.6×10^{-7}$ | 0.99 | $4.2×10^{-5}$ |
| 3301 | BRK1 | 0.41 | $8.6×10^{-7}$ | 0.34 | $2.2×10^{-4}$ |
| 3302 | CRLS1 | -0.46 | $8.6×10^{-7}$ | -0.61 | $1.7×10^{-5}$ |
| 3303 | KRTAP1-1 | 2.62 | $8.6×10^{-7}$ | 1.74 | 0.009 |
| 3304 | PBX1 | -0.93 | $8.7×10^{-7}$ | -1.04 | $1.1×10^{-4}$ |
| 3305 | ENSG00000283511.1 | 2.42 | $8.7×10^{-7}$ | 1.88 | 0.002 |
| 3306 | MARF1 | -0.64 | $8.7×10^{-7}$ | -0.83 | $6.9×10^{-5}$ |
| 3307 | EPC2 | -0.88 | $8.7×10^{-7}$ | -0.62 | $1.2×10^{-4}$ |
| 3308 | WDR82 | -0.47 | $8.7×10^{-7}$ | -0.46 | $3.9×10^{-4}$ |
| 3309 | ENSG00000234432.4 | 2.25 | $8.8×10^{-7}$ | 2.19 | $4.2×10^{-4}$ |
| 3310 | ENSG00000270987.1 | 2.48 | $8.8×10^{-7}$ | 3.13 | $1.3×10^{-4}$ |
| 3311 | SHBG | 0.98 | $8.8×10^{-7}$ | 0.86 | 0.029 |
| 3312 | ENSG00000272123.1 | 2.54 | $8.9×10^{-7}$ | 2.69 | 0.002 |
| 3313 | KIAA1109 | -0.92 | $8.9×10^{-7}$ | -1.06 | $1.2×10^{-4}$ |
| 3314 | AMDHD1 | 0.96 | $9.0×10^{-7}$ | 0.96 | 0.004 |
| 3315 | DRG1 | -0.48 | $9.0×10^{-7}$ | -0.49 | $9.3×10^{-6}$ |
| 3316 | IQCG | -0.75 | $9.0×10^{-7}$ | -0.90 | $3.0×10^{-5}$ |
| 3317 | PRRC2C | -1.03 | $9.0×10^{-7}$ | -0.63 | $2.3×10^{-4}$ |
| 3318 | MORC2 | -0.58 | $9.0×10^{-7}$ | -0.55 | $2.4×10^{-4}$ |
| 3319 | RNF2 | -0.57 | $9.0×10^{-7}$ | -0.51 | 0.005 |
| 3320 | PRKAR1A | -0.35 | $9.0×10^{-7}$ | -0.31 | $8.1×10^{-5}$ |
| 3321 | CDC27 | -0.88 | $9.1×10^{-7}$ | -0.83 | $3.2×10^{-5}$ |
| 3322 | CORT | 2.25 | $9.1×10^{-7}$ | 1.12 | 0.085 |
| 3323 | TAOK3 | -0.71 | $9.2×10^{-7}$ | -0.94 | $6.3×10^{-6}$ |
| 3324 | BROX | -0.66 | $9.3×10^{-7}$ | -0.50 | $1.8×10^{-5}$ |
| 3325 | ZNF280C | -0.89 | $9.3×10^{-7}$ | -0.58 | 0.014 |
| 3326 | SLC6A8 | 0.98 | $9.4×10^{-7}$ | 0.96 | $2.6×10^{-5}$ |
| 3327 | COBLL1 | 1.14 | $9.4×10^{-7}$ | 1.10 | $5.8×10^{-5}$ |
| 3328 | TONSL-AS1 | 1.46 | $9.4×10^{-7}$ | 1.52 | 0.001 |
| 3329 | KLF12 | -0.95 | $9.5×10^{-7}$ | -1.35 | $8.6×10^{-6}$ |
| 3330 | MCAT | 0.48 | $9.5×10^{-7}$ | 0.36 | 0.014 |
| 3331 | TCEAL4 | 0.51 | $9.5×10^{-7}$ | 0.35 | $1.7×10^{-4}$ |
| 3332 | TEC | -1.22 | $9.5×10^{-7}$ | -0.84 | $3.4×10^{-4}$ |
| 3333 | SRP14 | 0.45 | $9.5×10^{-7}$ | 0.44 | $3.9×10^{-5}$ |
| 3334 | MIER3 | -0.93 | $9.6×10^{-7}$ | -0.62 | $1.4×10^{-4}$ |
| 3335 | USP21 | 0.75 | $9.6×10^{-7}$ | 0.54 | $4.3×10^{-5}$ |
| 3336 | TBCK | -0.93 | $9.6×10^{-7}$ | -1.16 | $6.8×10^{-5}$ |
| 3337 | FRMPD2 | 2.67 | $9.7×10^{-7}$ | 3.36 | $3.8×10^{-4}$ |
| 3338 | ATP2A1-AS1 | 1.36 | $9.7×10^{-7}$ | 1.18 | $1.1×10^{-4}$ |
| 3339 | FXR2 | 0.63 | $9.8×10^{-7}$ | 0.74 | $1.1×10^{-6}$ |
| 3340 | ENSG00000289142.1 | 2.37 | $9.8×10^{-7}$ | 2.70 | $2.7×10^{-4}$ |
| 3341 | RASA2 | -1.19 | $9.8×10^{-7}$ | -0.79 | 0.002 |
| 3342 | MZT1 | 0.79 | $9.9×10^{-7}$ | 0.58 | $3.8×10^{-4}$ |
| 3343 | MAP3K4-AS1 | 1.31 | $9.9×10^{-7}$ | 1.61 | $9.6×10^{-6}$ |
| 3344 | LEO1 | -0.50 | $9.9×10^{-7}$ | -0.54 | $1.4×10^{-4}$ |
| 3345 | ENSG00000258789.1 | 1.78 | $1.0×10^{-6}$ | 2.14 | $8.1×10^{-4}$ |
| 3346 | ENSG00000280088.1 | -1.10 | $1.0×10^{-6}$ | -1.41 | $4.7×10^{-5}$ |
| 3347 | LINC01151 | 2.42 | $1.0×10^{-6}$ | 2.88 | $2.0×10^{-5}$ |

| Rank | Gene identifier | Versus all log2FC | Versus all q value | Versus healthy log2FC | Versus healthy q value |
|---|---|---|---|---|---|
| 3348 | SOCS5 | -1.05 | $1.0×10^{-6}$ | -1.16 | $5.1×10^{-5}$ |
| 3349 | MIS18BP1 | -1.25 | $1.0×10^{-6}$ | -1.05 | $5.0×10^{-5}$ |
| 3350 | FAM174A | 0.64 | $1.0×10^{-6}$ | 0.41 | 0.002 |
| 3351 | ENSG00000286369.2 | 2.54 | $1.0×10^{-6}$ | 2.35 | 0.002 |
| 3352 | USP25 | -0.93 | $1.0×10^{-6}$ | -0.72 | $8.8×10^{-5}$ |
| 3353 | DENND1B | -1.16 | $1.0×10^{-6}$ | -1.07 | $3.7×10^{-4}$ |
| 3354 | CYP2U1 | 0.89 | $1.0×10^{-6}$ | 0.66 | $4.4×10^{-5}$ |
| 3355 | LCE1F | 1.64 | $1.1×10^{-6}$ | 1.52 | 0.003 |
| 3356 | PMAIP1 | 3.06 | $1.1×10^{-6}$ | 4.60 | $3.4×10^{-8}$ |
| 3357 | NDUFA3P4 | 2.22 | $1.1×10^{-6}$ | 2.08 | 0.003 |
| 3358 | UBE2D3 | -1.15 | $1.1×10^{-6}$ | -0.78 | $1.7×10^{-6}$ |
| 3359 | ENSG00000286138.2 | 2.83 | $1.1×10^{-6}$ | 2.64 | 0.002 |
| 3360 | LINC01940 | 1.93 | $1.1×10^{-6}$ | 1.87 | $1.5×10^{-7}$ |
| 3361 | ZMAT5 | 0.43 | $1.1×10^{-6}$ | 0.35 | 0.011 |
| 3362 | ENSG00000272079.2 | 2.65 | $1.1×10^{-6}$ | 3.26 | $1.6×10^{-5}$ |
| 3363 | CPT1A | -0.82 | $1.1×10^{-6}$ | -0.74 | $1.4×10^{-5}$ |
| 3364 | ENSG00000240687.3 | 1.56 | $1.1×10^{-6}$ | 0.83 | 0.001 |
| 3365 | NDUFB10 | 0.52 | $1.1×10^{-6}$ | 0.38 | 0.001 |
| 3366 | NFX1 | -0.51 | $1.1×10^{-6}$ | -0.51 | $2.4×10^{-4}$ |
| 3367 | ZC3HC1 | -0.74 | $1.1×10^{-6}$ | -0.65 | $3.3×10^{-5}$ |
| 3368 | ARHGAP32 | -0.88 | $1.1×10^{-6}$ | -1.04 | $1.2×10^{-4}$ |
| 3369 | TMEM151A | 1.97 | $1.1×10^{-6}$ | 1.58 | 0.017 |
| 3370 | MLLT3 | -1.48 | $1.1×10^{-6}$ | -1.30 | $1.3×10^{-5}$ |
| 3371 | DLX2 | 1.80 | $1.1×10^{-6}$ | 2.05 | $2.7×10^{-4}$ |
| 3372 | RPL29P14 | 2.47 | $1.1×10^{-6}$ | 2.06 | 0.004 |
| 3373 | SMCHD1 | -1.42 | $1.1×10^{-6}$ | -1.06 | $4.5×10^{-5}$ |
| 3374 | CDH11 | -0.63 | $1.1×10^{-6}$ | -0.49 | $2.3×10^{-4}$ |
| 3375 | GDF9 | 2.18 | $1.1×10^{-6}$ | 1.57 | 0.032 |
| 3376 | DUS4L | -1.11 | $1.1×10^{-6}$ | -0.99 | $3.3×10^{-4}$ |
| 3377 | SPINT2 | 1.08 | $1.1×10^{-6}$ | 1.42 | $3.7×10^{-5}$ |
| 3378 | POR | -0.70 | $1.1×10^{-6}$ | -0.59 | $1.1×10^{-5}$ |
| 3379 | ENSG00000269600.2 | 2.51 | $1.1×10^{-6}$ | 2.08 | 0.026 |
| 3380 | ENSG00000272115.1 | 2.45 | $1.1×10^{-6}$ | 2.85 | $7.1×10^{-4}$ |
| 3381 | ENSG00000258377.1 | 1.72 | $1.1×10^{-6}$ | 2.02 | $2.2×10^{-4}$ |
| 3382 | ENSG00000255108.1 | 2.29 | $1.1×10^{-6}$ | 2.05 | 0.006 |
| 3383 | YIF1B | 0.53 | $1.1×10^{-6}$ | 0.29 | 0.044 |
| 3384 | ENSG00000253190.4 | 2.51 | $1.1×10^{-6}$ | 2.91 | 0.001 |
| 3385 | PRADC1 | 1.36 | $1.1×10^{-6}$ | 0.53 | 0.009 |
| 3386 | EFCAB1 | 1.94 | $1.2×10^{-6}$ | 1.29 | $3.0×10^{-4}$ |
| 3387 | ENSG00000289550.1 | 2.34 | $1.2×10^{-6}$ | 3.21 | $1.9×10^{-4}$ |
| 3388 | MRPS33 | 0.47 | $1.2×10^{-6}$ | 0.46 | $7.5×10^{-4}$ |
| 3389 | ENSG00000250657.1 | 1.86 | $1.2×10^{-6}$ | 1.47 | 0.006 |
| 3390 | RNF7 | 0.52 | $1.2×10^{-6}$ | 0.68 | $9.3×10^{-7}$ |
| 3391 | ENSG00000278959.1 | 2.28 | $1.2×10^{-6}$ | 3.26 | $4.7×10^{-5}$ |
| 3392 | FAM86B1 | 1.13 | $1.2×10^{-6}$ | 1.31 | $1.3×10^{-4}$ |
| 3393 | TRMT10C | 0.48 | $1.2×10^{-6}$ | 0.58 | $1.3×10^{-4}$ |
| 3394 | FAM86JP | 1.40 | $1.2×10^{-6}$ | 0.58 | 0.01 |
| 3395 | GPHN | -1.21 | $1.2×10^{-6}$ | -1.72 | $7.3×10^{-7}$ |
| 3396 | ENSG00000277453.1 | 2.67 | $1.2×10^{-6}$ | 2.39 | 0.009 |
| 3397 | POLK | -1.03 | $1.2×10^{-6}$ | -0.90 | $2.7×10^{-5}$ |

| Rank | Gene identifier | Versus all log2FC | Versus all q value | Versus healthy log2FC | Versus healthy q value |
| --- | --- | --- | --- | --- | --- |
| 3398 | ENSG00000287534.1 | 2.65 | $1.2×10^{-6}$ | 3.27 | $4.8×10^{-5}$ |
| 3399 | PIP5K1C | -0.64 | $1.2×10^{-6}$ | -0.88 | $1.6×10^{-7}$ |
| 3400 | CLASRP | -0.44 | $1.2×10^{-6}$ | -0.33 | 0.009 |
| 3401 | ZMYM5 | -0.75 | $1.2×10^{-6}$ | -0.67 | $5.9×10^{-5}$ |
| 3402 | HIGD2A | 0.44 | $1.2×10^{-6}$ | 0.40 | $3.3×10^{-4}$ |
| 3403 | ENSG00000273576.1 | -1.37 | $1.2×10^{-6}$ | -0.91 | 0.004 |
| 3404 | BCAS3 | -1.00 | $1.2×10^{-6}$ | -1.23 | $3.7×10^{-5}$ |
| 3405 | EXO5 | 0.71 | $1.2×10^{-6}$ | 0.55 | $5.9×10^{-4}$ |
| 3406 | ARL14EP | 0.36 | $1.2×10^{-6}$ | 0.39 | $1.6×10^{-4}$ |
| 3407 | TAGLN3 | 3.46 | $1.2×10^{-6}$ | 4.53 | $8.3×10^{-5}$ |
| 3408 | MAP4K4 | -0.92 | $1.2×10^{-6}$ | -0.80 | $1.9×10^{-6}$ |
| 3409 | ENSG00000269792.1 | 2.74 | $1.2×10^{-6}$ | 3.09 | $4.4×10^{-4}$ |
| 3410 | BNIP2 | -0.71 | $1.2×10^{-6}$ | -0.69 | $5.6×10^{-5}$ |
| 3411 | ARSJ | -1.03 | $1.2×10^{-6}$ | -0.78 | $1.1×10^{-4}$ |
| 3412 | NEURL1B | 1.65 | $1.2×10^{-6}$ | 0.88 | $4.8×10^{-5}$ |
| 3413 | CA11 | 1.26 | $1.2×10^{-6}$ | 1.08 | $2.5×10^{-5}$ |
| 3414 | CHADL | 1.50 | $1.3×10^{-6}$ | 0.81 | 0.027 |
| 3415 | RFX8 | -1.03 | $1.3×10^{-6}$ | -0.67 | $9.7×10^{-4}$ |
| 3416 | ENSG00000271653.1 | 2.70 | $1.3×10^{-6}$ | 3.06 | $2.4×10^{-4}$ |
| 3417 | FUNDC1 | 0.50 | $1.3×10^{-6}$ | 0.53 | $8.9×10^{-5}$ |
| 3418 | TRAPPC4 | 0.42 | $1.3×10^{-6}$ | 0.42 | 0.002 |
| 3419 | RNF5 | 0.46 | $1.3×10^{-6}$ | 0.42 | $5.8×10^{-4}$ |
| 3420 | COQ8A | 1.16 | $1.3×10^{-6}$ | 0.69 | $3.0×10^{-4}$ |
| 3421 | ZMPSTE24 | 0.37 | $1.3×10^{-6}$ | 0.21 | 0.004 |
| 3422 | TCF20 | -0.63 | $1.3×10^{-6}$ | -0.58 | $8.3×10^{-5}$ |
| 3423 | EIF4G1 | -0.36 | $1.3×10^{-6}$ | -0.37 | $4.9×10^{-6}$ |
| 3424 | WDR5B | -0.57 | $1.3×10^{-6}$ | -0.63 | $2.6×10^{-4}$ |
| 3425 | SPACA9 | 1.00 | $1.3×10^{-6}$ | 0.54 | $6.1×10^{-4}$ |
| 3426 | ZFAT | -0.54 | $1.3×10^{-6}$ | -0.51 | 0.002 |
| 3427 | ENSG00000289384.1 | -1.09 | $1.3×10^{-6}$ | -0.92 | $1.6×10^{-5}$ |
| 3428 | DHX9 | -0.45 | $1.3×10^{-6}$ | -0.57 | $3.4×10^{-6}$ |
| 3429 | REEP6 | 1.50 | $1.3×10^{-6}$ | 0.92 | $5.8×10^{-5}$ |
| 3430 | ZFP69B | 1.26 | $1.3×10^{-6}$ | 0.58 | 0.006 |
| 3431 | EXOSC3 | -0.63 | $1.3×10^{-6}$ | -0.45 | 0.003 |
| 3432 | ABR | -0.91 | $1.3×10^{-6}$ | -0.97 | $1.2×10^{-6}$ |
| 3433 | ENSG00000287825.2 | 1.24 | $1.3×10^{-6}$ | 1.82 | $5.6×10^{-5}$ |
| 3434 | C11ORF45 | 1.13 | $1.3×10^{-6}$ | 0.75 | $2.1×10^{-4}$ |
| 3435 | CAPN10-DT | 0.93 | $1.3×10^{-6}$ | 1.19 | $2.8×10^{-4}$ |
| 3436 | ITPRID2-DT | 2.37 | $1.3×10^{-6}$ | 3.07 | $1.2×10^{-4}$ |
| 3437 | C1ORF112 | -1.13 | $1.3×10^{-6}$ | -1.31 | $1.1×10^{-4}$ |
| 3438 | MARCHF10 | 2.88 | $1.3×10^{-6}$ | 3.44 | $3.8×10^{-5}$ |
| 3439 | C11ORF1 | 0.71 | $1.3×10^{-6}$ | 0.53 | $4.3×10^{-4}$ |
| 3440 | ENSG00000268678.1 | 2.61 | $1.3×10^{-6}$ | 3.49 | $6.8×10^{-5}$ |
| 3441 | ENSG00000275552.1 | 2.45 | $1.3×10^{-6}$ | 3.24 | $7.7×10^{-4}$ |
| 3442 | KL | 2.82 | $1.3×10^{-6}$ | 4.55 | $8.6×10^{-6}$ |
| 3443 | TRIM35 | 0.85 | $1.4×10^{-6}$ | 1.11 | $1.3×10^{-6}$ |
| 3444 | ENSG00000267244.5 | 2.46 | $1.4×10^{-6}$ | 2.93 | $1.9×10^{-4}$ |
| 3445 | ENSG00000277806.1 | -1.66 | $1.4×10^{-6}$ | -1.90 | $2.0×10^{-4}$ |
| 3446 | ENSG00000253917.4 | 2.94 | $1.4×10^{-6}$ | 2.59 | 0.017 |
| 3447 | UBL5 | 0.44 | $1.4×10^{-6}$ | 0.51 | $1.0×10^{-4}$ |

| Rank | Gene identifier | Versus all log2FC | Versus all q value | Versus healthy log2FC | Versus healthy q value |
| --- | --- | --- | --- | --- | --- |
| 3448 | ENSG00000278330.1 | 2.61 | $1.4×10^{-6}$ | 3.62 | $3.0×10^{-5}$ |
| 3449 | AMPD1 | 2.40 | $1.4×10^{-6}$ | 2.11 | 0.007 |
| 3450 | MRPL46 | 0.45 | $1.4×10^{-6}$ | 0.53 | $4.0×10^{-5}$ |
| 3451 | LRTOMT | 1.34 | $1.4×10^{-6}$ | 2.15 | $6.3×10^{-5}$ |
| 3452 | LCMT1-AS1 | 1.33 | $1.4×10^{-6}$ | 2.08 | 0.001 |
| 3453 | CUL4B | -0.87 | $1.4×10^{-6}$ | -0.62 | $1.8×10^{-4}$ |
| 3454 | FHIP2B | 0.65 | $1.4×10^{-6}$ | 0.50 | $1.7×10^{-5}$ |
| 3455 | PLPP3 | -1.42 | $1.4×10^{-6}$ | -1.51 | $1.5×10^{-5}$ |
| 3456 | DPH1 | 0.57 | $1.4×10^{-6}$ | 0.67 | $8.2×10^{-6}$ |
| 3457 | ENSG00000287731.1 | 2.29 | $1.4×10^{-6}$ | 2.50 | 0.008 |
| 3458 | LUARIS | 3.02 | $1.4×10^{-6}$ | 4.24 | $4.8×10^{-7}$ |
| 3459 | ENSG00000283525.1 | 2.60 | $1.4×10^{-6}$ | 2.85 | $2.1×10^{-4}$ |
| 3460 | C11ORF24 | 0.65 | $1.4×10^{-6}$ | 0.36 | 0.004 |
| 3461 | PXDC1 | -0.86 | $1.4×10^{-6}$ | -0.68 | $1.2×10^{-5}$ |
| 3462 | COX7C | 0.53 | $1.4×10^{-6}$ | 0.54 | $2.8×10^{-5}$ |
| 3463 | EML2-AS1 | 1.60 | $1.5×10^{-6}$ | 1.92 | $5.1×10^{-4}$ |
| 3464 | PLPP7 | 1.02 | $1.5×10^{-6}$ | 0.70 | $2.4×10^{-5}$ |
| 3465 | SFPQ | -1.18 | $1.5×10^{-6}$ | -0.97 | $2.6×10^{-6}$ |
| 3466 | TDRD3 | -1.00 | $1.5×10^{-6}$ | -1.21 | $6.7×10^{-6}$ |
| 3467 | ASAH1 | 0.55 | $1.5×10^{-6}$ | 0.41 | $3.7×10^{-4}$ |
| 3468 | CCER2 | 2.95 | $1.5×10^{-6}$ | 3.68 | $4.3×10^{-6}$ |
| 3469 | ZFTA | 0.84 | $1.5×10^{-6}$ | 0.60 | $5.2×10^{-7}$ |
| 3470 | IL17D | 1.07 | $1.5×10^{-6}$ | 0.92 | 0.002 |
| 3471 | ENSG00000254093.9 | 0.71 | $1.5×10^{-6}$ | 0.77 | 0.002 |
| 3472 | BBX | -1.20 | $1.5×10^{-6}$ | -0.85 | $4.9×10^{-6}$ |
| 3473 | TDH | 2.56 | $1.5×10^{-6}$ | 3.10 | $1.3×10^{-4}$ |
| 3474 | HRAS | 0.55 | $1.5×10^{-6}$ | 0.34 | 0.041 |
| 3475 | SLC35B4 | 0.59 | $1.5×10^{-6}$ | 0.58 | $3.7×10^{-6}$ |
| 3476 | CENATAC | 0.63 | $1.5×10^{-6}$ | 0.92 | $5.9×10^{-5}$ |
| 3477 | MRPS17 | 0.57 | $1.5×10^{-6}$ | 0.59 | $3.4×10^{-4}$ |
| 3478 | LMNTD1 | 2.65 | $1.5×10^{-6}$ | 3.00 | $1.7×10^{-4}$ |
| 3479 | NDUFV1 | 0.64 | $1.5×10^{-6}$ | 0.33 | 0.005 |
| 3480 | XPO5 | -0.86 | $1.5×10^{-6}$ | -0.66 | $3.3×10^{-5}$ |
| 3481 | POLR2J | 0.48 | $1.5×10^{-6}$ | 0.41 | $3.3×10^{-4}$ |
| 3482 | MRPL2 | 0.39 | $1.5×10^{-6}$ | 0.50 | $1.8×10^{-4}$ |
| 3483 | DCAF4L1 | 2.23 | $1.5×10^{-6}$ | 3.39 | $4.7×10^{-5}$ |
| 3484 | GEN1 | -0.96 | $1.5×10^{-6}$ | -0.79 | $6.6×10^{-5}$ |
| 3485 | CCNB1 | -1.01 | $1.5×10^{-6}$ | -0.86 | $2.4×10^{-6}$ |
| 3486 | TIGD7 | -0.67 | $1.6×10^{-6}$ | -0.58 | 0.006 |
| 3487 | ENSG00000285952.1 | 2.58 | $1.6×10^{-6}$ | 2.88 | 0.007 |
| 3488 | ENSG00000260366.1 | 2.58 | $1.6×10^{-6}$ | 2.70 | 0.002 |
| 3489 | ENSG00000258938.1 | 1.04 | $1.6×10^{-6}$ | 0.78 | 0.003 |
| 3490 | ZNF830 | 0.57 | $1.6×10^{-6}$ | 0.63 | $4.9×10^{-5}$ |
| 3491 | PTENP1-AS | 2.31 | $1.6×10^{-6}$ | 2.95 | $2.6×10^{-4}$ |
| 3492 | ZFAND3 | -0.79 | $1.6×10^{-6}$ | -0.54 | $6.1×10^{-5}$ |
| 3493 | ENSG00000286485.1 | 1.86 | $1.6×10^{-6}$ | 1.85 | 0.02 |
| 3494 | LONP2 | -0.54 | $1.6×10^{-6}$ | -0.70 | $1.3×10^{-5}$ |
| 3495 | TRAPPC5 | 0.53 | $1.6×10^{-6}$ | 0.49 | 0.003 |
| 3496 | ARMC7 | 0.63 | $1.6×10^{-6}$ | 0.40 | 0.003 |
| 3497 | CDIPT | 0.57 | $1.6×10^{-6}$ | 0.42 | $2.9×10^{-4}$ |

| Rank | Gene identifier | Versus all log2FC | Versus all q value | Versus healthy log2FC | Versus healthy q value |
| --- | --- | --- | --- | --- | --- |
| 3498 | POLG-DT | 2.36 | $1.6×10^{-6}$ | 2.24 | 0.007 |
| 3499 | MUL1 | 0.73 | $1.6×10^{-6}$ | 0.94 | $7.9×10^{-6}$ |
| 3500 | LINC00706 | 2.92 | $1.6×10^{-6}$ | 3.83 | $1.5×10^{-5}$ |
| 3501 | WDR20 | -0.45 | $1.6×10^{-6}$ | -0.36 | 0.001 |
| 3502 | CBLB | -1.56 | $1.6×10^{-6}$ | -1.07 | $1.2×10^{-4}$ |
| 3503 | MIEF1 | 0.65 | $1.6×10^{-6}$ | 0.72 | $3.9×10^{-6}$ |
| 3504 | NOX5 | 1.62 | $1.6×10^{-6}$ | 1.61 | $2.6×10^{-5}$ |
| 3505 | USP39 | -0.32 | $1.6×10^{-6}$ | -0.38 | $6.6×10^{-5}$ |
| 3506 | CTDSP2 | -1.26 | $1.6×10^{-6}$ | -1.24 | $2.8×10^{-6}$ |
| 3507 | MORN4 | 0.97 | $1.6×10^{-6}$ | 0.54 | $2.1×10^{-4}$ |
| 3508 | RGS2 | 1.33 | $1.7×10^{-6}$ | 1.48 | $2.2×10^{-6}$ |
| 3509 | TK1 | 0.75 | $1.7×10^{-6}$ | 0.41 | 0.003 |
| 3510 | C1ORF216 | 0.90 | $1.7×10^{-6}$ | 0.56 | $1.5×10^{-4}$ |
| 3511 | ARMCX5 | -1.03 | $1.7×10^{-6}$ | -1.14 | $3.7×10^{-5}$ |
| 3512 | TMEM59L | 1.05 | $1.7×10^{-6}$ | 1.21 | $6.4×10^{-4}$ |
| 3513 | APOOL | -0.46 | $1.7×10^{-6}$ | -0.48 | $9.5×10^{-4}$ |
| 3514 | ENSG00000255983.1 | 1.78 | $1.7×10^{-6}$ | 1.82 | 0.018 |
| 3515 | SMC5 | -0.70 | $1.7×10^{-6}$ | -0.76 | $1.4×10^{-4}$ |
| 3516 | PCBP1 | 0.25 | $1.7×10^{-6}$ | 0.22 | 0.002 |
| 3517 | FBXO34 | -0.54 | $1.7×10^{-6}$ | -0.48 | $2.7×10^{-4}$ |
| 3518 | REXO2 | 0.39 | $1.7×10^{-6}$ | 0.28 | $7.1×10^{-4}$ |
| 3519 | KRTCAP2 | 0.79 | $1.7×10^{-6}$ | 0.99 | $2.6×10^{-6}$ |
| 3520 | UVRAG | -0.97 | $1.7×10^{-6}$ | -0.60 | $7.0×10^{-5}$ |
| 3521 | S100A2 | 1.35 | $1.7×10^{-6}$ | 1.58 | $8.7×10^{-6}$ |
| 3522 | LZIC | -0.59 | $1.7×10^{-6}$ | -0.78 | $9.2×10^{-5}$ |
| 3523 | ENSG00000242588.6 | -1.61 | $1.7×10^{-6}$ | -0.98 | $8.5×10^{-4}$ |
| 3524 | TSPAN1 | 0.91 | $1.8×10^{-6}$ | 0.52 | 0.088 |
| 3525 | ZNF32 | 0.99 | $1.8×10^{-6}$ | 0.64 | $1.5×10^{-5}$ |
| 3526 | MYMX | 2.39 | $1.8×10^{-6}$ | 2.78 | $5.7×10^{-4}$ |
| 3527 | TMEM101 | 0.57 | $1.8×10^{-6}$ | 0.44 | 0.001 |
| 3528 | CLGN | 0.58 | $1.8×10^{-6}$ | 0.42 | $2.5×10^{-4}$ |
| 3529 | PLCG1-AS1 | 1.39 | $1.8×10^{-6}$ | 1.45 | 0.004 |
| 3530 | SERP2 | 0.59 | $1.8×10^{-6}$ | 0.34 | 0.028 |
| 3531 | WIPF1 | -0.74 | $1.8×10^{-6}$ | -0.87 | $7.0×10^{-6}$ |
| 3532 | MAT2A | -0.68 | $1.8×10^{-6}$ | -0.46 | 0.001 |
| 3533 | ZBTB7A | -0.78 | $1.8×10^{-6}$ | -0.90 | $8.8×10^{-7}$ |
| 3534 | DUSP28 | 0.57 | $1.8×10^{-6}$ | 0.63 | 0.002 |
| 3535 | CYP20A1 | -0.71 | $1.8×10^{-6}$ | -0.88 | $8.7×10^{-6}$ |
| 3536 | CENPF | -1.07 | $1.8×10^{-6}$ | -1.27 | $1.4×10^{-6}$ |
| 3537 | ATP2B1 | -1.22 | $1.8×10^{-6}$ | -0.79 | $3.3×10^{-5}$ |
| 3538 | TPST1 | -0.68 | $1.8×10^{-6}$ | -0.88 | $1.2×10^{-5}$ |
| 3539 | VIPAS39 | -0.75 | $1.8×10^{-6}$ | -0.98 | $6.1×10^{-6}$ |
| 3540 | TAOK2 | 0.35 | $1.9×10^{-6}$ | 0.33 | $4.6×10^{-4}$ |
| 3541 | ENSG00000274515.1 | 2.18 | $1.9×10^{-6}$ | 2.16 | 0.002 |
| 3542 | HRCT1 | 1.57 | $1.9×10^{-6}$ | 0.76 | 0.007 |
| 3543 | IPO7 | -0.56 | $1.9×10^{-6}$ | -0.66 | $8.6×10^{-5}$ |
| 3544 | ARHGAP5 | -0.77 | $1.9×10^{-6}$ | -0.44 | 0.002 |
| 3545 | RBFOX2 | -0.70 | $1.9×10^{-6}$ | -0.93 | $5.8×10^{-6}$ |
| 3546 | EBF1 | -0.83 | $1.9×10^{-6}$ | -0.73 | 0.002 |
| 3547 | WNK1 | -0.60 | $1.9×10^{-6}$ | -0.61 | $5.2×10^{-4}$ |

| Rank | Gene identifier | Versus all log2FC | Versus all q value | Versus healthy log2FC | Versus healthy q value |
| --- | --- | --- | --- | --- | --- |
| 3548 | ENSG00000268650.3 | 2.52 | $1.9×10^{-6}$ | 2.87 | 0.002 |
| 3549 | LINC01569 | 1.60 | $1.9×10^{-6}$ | 1.69 | $1.1×10^{-5}$ |
| 3550 | ZNF816 | 0.87 | $1.9×10^{-6}$ | 0.82 | $1.6×10^{-6}$ |
| 3551 | ELFN1 | -1.13 | $1.9×10^{-6}$ | -1.01 | $2.5×10^{-5}$ |
| 3552 | EBF3 | -1.15 | $1.9×10^{-6}$ | -1.20 | $1.1×10^{-4}$ |
| 3553 | RPS27L | 0.55 | $1.9×10^{-6}$ | 0.45 | $1.5×10^{-5}$ |
| 3554 | KPNA4 | -0.68 | $1.9×10^{-6}$ | -0.46 | $4.7×10^{-4}$ |
| 3555 | ISLR2 | 3.06 | $1.9×10^{-6}$ | 3.61 | $3.5×10^{-4}$ |
| 3556 | KDM4B | -0.66 | $1.9×10^{-6}$ | -0.68 | $2.2×10^{-6}$ |
| 3557 | ENSG00000259828.1 | 3.34 | $1.9×10^{-6}$ | 4.11 | $5.1×10^{-6}$ |
| 3558 | ENSG00000261526.2 | 1.21 | $1.9×10^{-6}$ | 1.50 | $6.3×10^{-4}$ |
| 3559 | ENSG00000271853.5 | 0.74 | $2.0×10^{-6}$ | 0.84 | 0.002 |
| 3560 | MDN1 | -0.88 | $2.0×10^{-6}$ | -0.92 | $3.5×10^{-4}$ |
| 3561 | ARFGEF2 | -0.58 | $2.0×10^{-6}$ | -0.58 | $1.9×10^{-4}$ |
| 3562 | NRN1L | 2.77 | $2.0×10^{-6}$ | 2.32 | 0.022 |
| 3563 | UBAP1 | -0.77 | $2.0×10^{-6}$ | -0.54 | $4.7×10^{-5}$ |
| 3564 | ENSG00000283355.1 | 2.02 | $2.0×10^{-6}$ | 1.96 | 0.004 |
| 3565 | INPP1 | 0.52 | $2.0×10^{-6}$ | 0.55 | $1.7×10^{-5}$ |
| 3566 | SH3PXD2A-AS1 | 2.74 | $2.0×10^{-6}$ | 2.62 | 0.009 |
| 3567 | ATXN1-AS1 | 1.47 | $2.0×10^{-6}$ | 1.16 | $7.6×10^{-6}$ |
| 3568 | SHLD2 | -1.05 | $2.0×10^{-6}$ | -0.97 | $1.5×10^{-5}$ |
| 3569 | TMEM239 | 2.78 | $2.0×10^{-6}$ | 3.86 | $1.3×10^{-4}$ |
| 3570 | MTMR10 | -0.58 | $2.0×10^{-6}$ | -0.55 | 0.003 |
| 3571 | CEBPA | 1.38 | $2.0×10^{-6}$ | 1.52 | $1.6×10^{-6}$ |
| 3572 | EIF3E | -0.63 | $2.0×10^{-6}$ | -0.78 | $5.9×10^{-5}$ |
| 3573 | ZNF277 | -1.07 | $2.0×10^{-6}$ | -0.90 | $8.3×10^{-5}$ |
| 3574 | BUB1 | -1.24 | $2.0×10^{-6}$ | -1.43 | $1.2×10^{-6}$ |
| 3575 | MCF2L | 1.52 | $2.0×10^{-6}$ | 1.14 | $1.6×10^{-5}$ |
| 3576 | TMEM201 | 0.65 | $2.0×10^{-6}$ | 0.82 | $2.4×10^{-5}$ |
| 3577 | ENSG00000289028.1 | 1.29 | $2.0×10^{-6}$ | 1.25 | 0.019 |
| 3578 | OGDH | -0.48 | $2.1×10^{-6}$ | -0.49 | $8.2×10^{-6}$ |
| 3579 | RNF41 | 0.56 | $2.1×10^{-6}$ | 0.38 | $8.6×10^{-5}$ |
| 3580 | OGT | -0.52 | $2.1×10^{-6}$ | -0.42 | 0.008 |
| 3581 | RCOR1 | -0.66 | $2.1×10^{-6}$ | -0.57 | $3.1×10^{-4}$ |
| 3582 | ENSG00000289507.1 | -1.80 | $2.1×10^{-6}$ | -1.73 | 0.012 |
| 3583 | DNAJC30 | 0.36 | $2.1×10^{-6}$ | 0.24 | 0.03 |
| 3584 | ENSG00000286039.2 | 0.76 | $2.1×10^{-6}$ | 0.32 | 0.013 |
| 3585 | POLR2A | -0.59 | $2.1×10^{-6}$ | -0.41 | 0.007 |
| 3586 | AKR7A3 | 1.52 | $2.1×10^{-6}$ | 1.34 | $8.1×10^{-5}$ |
| 3587 | LIG4 | 0.96 | $2.1×10^{-6}$ | 1.47 | $7.2×10^{-8}$ |
| 3588 | ENSG00000275223.1 | 1.65 | $2.1×10^{-6}$ | 1.76 | 0.001 |
| 3589 | LINC01132 | 2.53 | $2.1×10^{-6}$ | 3.44 | $6.0×10^{-4}$ |
| 3590 | ZFAND6 | -0.59 | $2.1×10^{-6}$ | -0.40 | $6.8×10^{-5}$ |
| 3591 | B4GALNT2 | 2.46 | $2.1×10^{-6}$ | 2.87 | $1.6×10^{-4}$ |
| 3592 | LINC00547 | 2.31 | $2.1×10^{-6}$ | 2.18 | 0.001 |
| 3593 | SEH1L | -0.83 | $2.1×10^{-6}$ | -0.80 | $2.9×10^{-6}$ |
| 3594 | RPAP2 | -0.53 | $2.1×10^{-6}$ | -0.59 | $9.9×10^{-4}$ |
| 3595 | CEP95 | -0.65 | $2.2×10^{-6}$ | -0.66 | $5.1×10^{-4}$ |
| 3596 | ADM5 | 2.37 | $2.2×10^{-6}$ | 1.49 | 0.015 |
| 3597 | LRRC74B | 2.22 | $2.2×10^{-6}$ | 2.52 | $3.5×10^{-4}$ |

| Rank | Gene identifier | Versus all log2FC | Versus all q value | Versus healthy log2FC | Versus healthy q value |
| --- | --- | --- | --- | --- | --- |
| 3598 | RNF216 | -0.84 | $2.2×10^{-6}$ | -0.86 | $1.2×10^{-5}$ |
| 3599 | ENSG00000289510.1 | 2.56 | $2.2×10^{-6}$ | 3.09 | $1.9×10^{-4}$ |
| 3600 | ENSG00000260267.1 | 0.61 | $2.2×10^{-6}$ | 0.60 | 0.016 |
| 3601 | UMAD1 | -0.51 | $2.2×10^{-6}$ | -0.57 | $3.6×10^{-4}$ |
| 3602 | PDF | 0.70 | $2.2×10^{-6}$ | 0.44 | 0.028 |
| 3603 | SLC25A51 | 0.64 | $2.2×10^{-6}$ | 0.24 | 0.009 |
| 3604 | RAP1A | -0.63 | $2.2×10^{-6}$ | -0.51 | $2.2×10^{-5}$ |
| 3605 | PALS1 | -0.63 | $2.2×10^{-6}$ | -0.66 | $1.1×10^{-4}$ |
| 3606 | TCF4 | -1.08 | $2.2×10^{-6}$ | -1.19 | $4.5×10^{-6}$ |
| 3607 | PPP2R5B | 0.53 | $2.3×10^{-6}$ | 0.55 | $1.1×10^{-4}$ |
| 3608 | ENSG00000228401.6 | 1.91 | $2.3×10^{-6}$ | 2.36 | $3.3×10^{-4}$ |
| 3609 | ZFP91 | -0.58 | $2.3×10^{-6}$ | -0.45 | $4.4×10^{-4}$ |
| 3610 | ENSG00000280367.1 | 2.34 | $2.3×10^{-6}$ | 2.34 | $7.2×10^{-4}$ |
| 3611 | MEOX1 | 2.82 | $2.3×10^{-6}$ | 3.29 | $8.3×10^{-4}$ |
| 3612 | GCC1 | 0.60 | $2.3×10^{-6}$ | 0.69 | $6.8×10^{-5}$ |
| 3613 | ENSG00000282021.1 | 2.37 | $2.3×10^{-6}$ | 1.94 | 0.024 |
| 3614 | OSBP | -0.39 | $2.3×10^{-6}$ | -0.31 | 0.001 |
| 3615 | B3GALT1 | -2.68 | $2.3×10^{-6}$ | -2.13 | 0.003 |
| 3616 | DLGAP4 | -0.59 | $2.3×10^{-6}$ | -0.67 | $8.1×10^{-6}$ |
| 3617 | PRPF4B | -0.74 | $2.3×10^{-6}$ | -0.48 | $7.7×10^{-4}$ |
| 3618 | CNTLN | -1.07 | $2.3×10^{-6}$ | -1.23 | $4.1×10^{-6}$ |
| 3619 | SF3A3 | -0.38 | $2.3×10^{-6}$ | -0.39 | $4.3×10^{-5}$ |
| 3620 | UBE2V2 | -0.54 | $2.3×10^{-6}$ | -0.38 | $9.5×10^{-4}$ |
| 3621 | UNC5B | 1.13 | $2.3×10^{-6}$ | 0.98 | $9.4×10^{-6}$ |
| 3622 | ENSG00000256678.1 | 2.18 | $2.3×10^{-6}$ | 2.46 | 0.005 |
| 3623 | KRT86 | 2.54 | $2.3×10^{-6}$ | 4.38 | $7.5×10^{-7}$ |
| 3624 | ZNF140 | -1.03 | $2.3×10^{-6}$ | -0.68 | $1.8×10^{-4}$ |
| 3625 | GYS1 | -0.76 | $2.4×10^{-6}$ | -0.80 | $1.1×10^{-6}$ |
| 3626 | VEZT | -0.59 | $2.4×10^{-6}$ | -0.88 | $1.3×10^{-5}$ |
| 3627 | PPM1B | -0.58 | $2.4×10^{-6}$ | -0.41 | 0.006 |
| 3628 | MID1IP1 | 0.53 | $2.4×10^{-6}$ | 0.49 | $1.5×10^{-6}$ |
| 3629 | USP7 | -0.55 | $2.4×10^{-6}$ | -0.64 | $1.6×10^{-4}$ |
| 3630 | HIRA | -1.17 | $2.4×10^{-6}$ | -0.85 | $1.2×10^{-5}$ |
| 3631 | MSC-AS1 | -0.96 | $2.4×10^{-6}$ | -0.68 | $2.1×10^{-4}$ |
| 3632 | LINC02202 | 1.15 | $2.4×10^{-6}$ | 1.09 | 0.001 |
| 3633 | CDC25B | -1.21 | $2.4×10^{-6}$ | -1.30 | $1.4×10^{-6}$ |
| 3634 | CFL1 | 0.32 | $2.5×10^{-6}$ | 0.30 | 0.002 |
| 3635 | SLC38A4 | 1.97 | $2.5×10^{-6}$ | 0.88 | 0.023 |
| 3636 | MYO1B | -0.75 | $2.5×10^{-6}$ | -0.74 | $8.7×10^{-6}$ |
| 3637 | ENSG00000286791.1 | 1.79 | $2.5×10^{-6}$ | 2.28 | $4.0×10^{-4}$ |
| 3638 | HDHD3 | 1.06 | $2.5×10^{-6}$ | 0.83 | $9.5×10^{-6}$ |
| 3639 | TECTA | -1.43 | $2.5×10^{-6}$ | -1.07 | 0.02 |
| 3640 | SGK3 | -0.54 | $2.5×10^{-6}$ | -0.66 | $4.1×10^{-4}$ |
| 3641 | KIF23-AS1 | 1.35 | $2.5×10^{-6}$ | 1.18 | $3.3×10^{-4}$ |
| 3642 | ENSG00000268533.1 | 2.16 | $2.5×10^{-6}$ | 2.53 | $8.9×10^{-4}$ |
| 3643 | FOXO4 | 0.80 | $2.6×10^{-6}$ | 0.75 | $7.2×10^{-6}$ |
| 3644 | USP14 | -0.40 | $2.6×10^{-6}$ | -0.36 | $1.0×10^{-4}$ |
| 3645 | GPR132 | 1.59 | $2.6×10^{-6}$ | 2.09 | $1.3×10^{-4}$ |
| 3646 | PRR35 | 2.90 | $2.6×10^{-6}$ | 3.21 | $1.2×10^{-4}$ |
| 3647 | ADSS1 | 1.00 | $2.6×10^{-6}$ | 0.97 | $1.6×10^{-4}$ |

| Rank | Gene identifier | Versus all log2FC | Versus all q value | Versus healthy log2FC | Versus healthy q value |
| --- | --- | --- | --- | --- | --- |
| 3648 | LINC00629 | 1.61 | $2.6×10^{-6}$ | 1.45 | 0.008 |
| 3649 | TJP2 | -0.71 | $2.6×10^{-6}$ | -0.81 | $2.9×10^{-6}$ |
| 3650 | YY1AP1 | -0.66 | $2.6×10^{-6}$ | -0.34 | 0.002 |
| 3651 | C2ORF88 | 1.67 | $2.6×10^{-6}$ | 1.29 | $1.8×10^{-5}$ |
| 3652 | MTBP | -1.14 | $2.6×10^{-6}$ | -1.38 | 0.001 |
| 3653 | RWDD2B | 0.57 | $2.6×10^{-6}$ | 0.44 | $8.8×10^{-5}$ |
| 3654 | FAM135A | -1.19 | $2.6×10^{-6}$ | -0.83 | $8.2×10^{-4}$ |
| 3655 | PSMD11 | -0.55 | $2.6×10^{-6}$ | -0.34 | 0.002 |
| 3656 | ENSG00000260588.1 | 2.55 | $2.6×10^{-6}$ | 3.73 | $2.4×10^{-6}$ |
| 3657 | ENSG00000237101.1 | 2.33 | $2.7×10^{-6}$ | 2.68 | 0.004 |
| 3658 | RPS6KA1 | 2.05 | $2.7×10^{-6}$ | 3.12 | $1.1×10^{-5}$ |
| 3659 | MRPS31 | -0.59 | $2.7×10^{-6}$ | -0.33 | 0.007 |
| 3660 | CHAC2 | 1.31 | $2.7×10^{-6}$ | 0.94 | 0.001 |
| 3661 | THAP10 | 0.93 | $2.7×10^{-6}$ | 1.31 | $9.5×10^{-6}$ |
| 3662 | ENSG00000254836.1 | 2.13 | $2.7×10^{-6}$ | 2.78 | $4.0×10^{-5}$ |
| 3663 | FOXD3 | 2.90 | $2.7×10^{-6}$ | 4.12 | $1.1×10^{-5}$ |
| 3664 | CD320 | 0.52 | $2.7×10^{-6}$ | 0.46 | $5.7×10^{-4}$ |
| 3665 | KLHL34 | 2.68 | $2.7×10^{-6}$ | 3.05 | $2.3×10^{-4}$ |
| 3666 | KCTD2 | 0.51 | $2.7×10^{-6}$ | 0.42 | $7.4×10^{-4}$ |
| 3667 | PMEPA1 | 1.85 | $2.7×10^{-6}$ | 1.96 | $4.9×10^{-5}$ |
| 3668 | FTX | -0.87 | $2.7×10^{-6}$ | -0.83 | $1.3×10^{-4}$ |
| 3669 | NPAP1P3 | 2.34 | $2.7×10^{-6}$ | 2.57 | 0.023 |
| 3670 | TIMM44 | 1.01 | $2.7×10^{-6}$ | 0.98 | $3.8×10^{-5}$ |
| 3671 | ENSG00000269246.1 | 2.41 | $2.7×10^{-6}$ | 3.51 | $7.2×10^{-6}$ |
| 3672 | ENSG00000252690.3 | 1.03 | $2.7×10^{-6}$ | 1.77 | $4.0×10^{-4}$ |
| 3673 | CGRRF1 | 0.48 | $2.7×10^{-6}$ | 0.53 | $1.4×10^{-4}$ |
| 3674 | IRAK3 | -0.94 | $2.7×10^{-6}$ | -0.80 | $9.4×10^{-4}$ |
| 3675 | CWC27 | -0.57 | $2.8×10^{-6}$ | -0.76 | $2.6×10^{-6}$ |
| 3676 | TUB | 0.89 | $2.8×10^{-6}$ | 0.63 | $1.4×10^{-6}$ |
| 3677 | UROD | 0.73 | $2.8×10^{-6}$ | 0.35 | 0.004 |
| 3678 | LYRM9 | 1.22 | $2.8×10^{-6}$ | 0.61 | $8.6×10^{-4}$ |
| 3679 | ENSG00000262766.1 | 1.87 | $2.8×10^{-6}$ | 1.52 | 0.008 |
| 3680 | ZSCAN2 | 0.79 | $2.8×10^{-6}$ | 0.54 | $2.3×10^{-4}$ |
| 3681 | COA7 | 0.85 | $2.8×10^{-6}$ | 1.07 | $9.2×10^{-7}$ |
| 3682 | ILVBL | 0.56 | $2.8×10^{-6}$ | 0.32 | 0.001 |
| 3683 | ADAT2 | 0.55 | $2.8×10^{-6}$ | 0.62 | $1.8×10^{-4}$ |
| 3684 | ENSG00000277639.2 | 0.79 | $2.8×10^{-6}$ | 0.51 | 0.013 |
| 3685 | MIR4435-2HG | -1.18 | $2.8×10^{-6}$ | -0.86 | $6.2×10^{-6}$ |
| 3686 | LYSMD1 | 0.75 | $2.8×10^{-6}$ | 0.90 | $1.5×10^{-5}$ |
| 3687 | NINJ2-AS1 | 0.74 | $2.8×10^{-6}$ | 0.84 | $3.9×10^{-5}$ |
| 3688 | PIN1 | 0.48 | $2.8×10^{-6}$ | 0.36 | $9.2×10^{-4}$ |
| 3689 | MFSD14B | -0.86 | $2.8×10^{-6}$ | -0.60 | $1.8×10^{-5}$ |
| 3690 | PTPN18 | 0.88 | $2.8×10^{-6}$ | 0.59 | $1.3×10^{-6}$ |
| 3691 | DOCK7 | -0.65 | $2.9×10^{-6}$ | -0.89 | $1.5×10^{-5}$ |
| 3692 | FAM50B | 0.98 | $2.9×10^{-6}$ | 0.75 | $1.1×10^{-6}$ |
| 3693 | PICK1 | 0.87 | $2.9×10^{-6}$ | 0.48 | 0.001 |
| 3694 | ENSG00000275450.1 | 2.55 | $2.9×10^{-6}$ | 2.34 | 0.004 |
| 3695 | ZNF438 | -1.34 | $2.9×10^{-6}$ | -0.75 | $3.0×10^{-4}$ |
| 3696 | TMEM86A | 1.07 | $2.9×10^{-6}$ | 1.50 | $8.7×10^{-6}$ |
| 3697 | ENSG00000223390.1 | 2.14 | $2.9×10^{-6}$ | 2.48 | 0.002 |

| Rank | Gene identifier | Versus all log2FC | Versus all q value | Versus healthy log2FC | Versus healthy q value |
|---|---|---|---|---|---|
| 3698 | ENSG00000288868.1 | 0.81 | $2.9×10^{-6}$ | 0.69 | 0.022 |
| 3699 | ATF6B | -0.56 | $2.9×10^{-6}$ | -0.66 | $4.0×10^{-6}$ |
| 3700 | HECTD4 | -0.61 | $2.9×10^{-6}$ | -0.79 | $4.8×10^{-4}$ |
| 3701 | CCDC6 | -0.62 | $2.9×10^{-6}$ | -0.67 | $1.3×10^{-5}$ |
| 3702 | PRKD3 | -0.78 | $2.9×10^{-6}$ | -0.97 | $1.7×10^{-5}$ |
| 3703 | RPL23AP97 | 1.87 | $2.9×10^{-6}$ | 1.53 | 0.021 |
| 3704 | SSBP1 | -0.46 | $3.0×10^{-6}$ | -0.36 | $1.2×10^{-4}$ |
| 3705 | ILDR2 | 2.51 | $3.0×10^{-6}$ | 3.34 | $1.1×10^{-5}$ |
| 3706 | OSBPL5 | -1.07 | $3.0×10^{-6}$ | -1.12 | $2.2×10^{-6}$ |
| 3707 | NSG1 | 2.40 | $3.0×10^{-6}$ | 1.75 | 0.005 |
| 3708 | LINC01936 | 1.75 | $3.0×10^{-6}$ | 1.75 | $6.5×10^{-4}$ |
| 3709 | PHB2 | 0.47 | $3.0×10^{-6}$ | 0.27 | 0.005 |
| 3710 | MYO9A | -0.89 | $3.0×10^{-6}$ | -1.21 | $8.2×10^{-5}$ |
| 3711 | SNX6 | -0.82 | $3.0×10^{-6}$ | -0.79 | $1.6×10^{-6}$ |
| 3712 | TMEM259 | 0.49 | $3.0×10^{-6}$ | 0.71 | $3.6×10^{-5}$ |
| 3713 | VTI1A | -0.91 | $3.0×10^{-6}$ | -0.65 | $8.2×10^{-5}$ |
| 3714 | ASB16-AS1 | 0.80 | $3.0×10^{-6}$ | 0.72 | $2.7×10^{-5}$ |
| 3715 | ENSG00000270580.5 | -1.26 | $3.0×10^{-6}$ | -0.70 | 0.002 |
| 3716 | SMAD3 | -0.53 | $3.0×10^{-6}$ | -0.52 | $7.9×10^{-4}$ |
| 3717 | VPS33B-DT | 2.07 | $3.0×10^{-6}$ | 1.50 | 0.016 |
| 3718 | ENSG00000277476.1 | 1.18 | $3.0×10^{-6}$ | 0.62 | 0.002 |
| 3719 | MTERF4 | 0.53 | $3.0×10^{-6}$ | 0.29 | 0.003 |
| 3720 | KNSTRN | -0.78 | $3.0×10^{-6}$ | -0.78 | $2.4×10^{-5}$ |
| 3721 | TMEM254 | 0.76 | $3.0×10^{-6}$ | 0.34 | 0.004 |
| 3722 | ENSG00000271882.1 | 1.30 | $3.0×10^{-6}$ | 0.74 | 0.036 |
| 3723 | FAM66C | 0.95 | $3.0×10^{-6}$ | 0.76 | 0.003 |
| 3724 | ZIC4 | 1.57 | $3.0×10^{-6}$ | 0.65 | 0.003 |
| 3725 | ENSG00000266947.2 | -1.86 | $3.0×10^{-6}$ | -1.24 | 0.012 |
| 3726 | TRIM45 | 1.55 | $3.1×10^{-6}$ | 1.29 | $5.0×10^{-6}$ |
| 3727 | CNTRL | -0.88 | $3.1×10^{-6}$ | -0.66 | $2.5×10^{-4}$ |
| 3728 | SLC12A4 | 0.41 | $3.1×10^{-6}$ | 0.42 | $1.4×10^{-5}$ |
| 3729 | KLHL20 | -0.60 | $3.1×10^{-6}$ | -0.71 | 0.001 |
| 3730 | ENSG00000280571.2 | 0.76 | $3.1×10^{-6}$ | 0.83 | $4.7×10^{-5}$ |
| 3731 | CAND1 | -0.65 | $3.1×10^{-6}$ | -0.59 | $4.3×10^{-4}$ |
| 3732 | ENSG00000289353.1 | 0.87 | $3.1×10^{-6}$ | 0.62 | $1.8×10^{-4}$ |
| 3733 | TRIM52-AS1 | 0.71 | $3.1×10^{-6}$ | 0.61 | 0.002 |
| 3734 | CACYBP | 0.60 | $3.1×10^{-6}$ | 0.39 | $9.1×10^{-4}$ |
| 3735 | ENSG00000289559.1 | 2.37 | $3.1×10^{-6}$ | 2.78 | $2.2×10^{-4}$ |
| 3736 | PGM2 | -0.48 | $3.1×10^{-6}$ | -0.61 | $1.1×10^{-4}$ |
| 3737 | HOXB6 | -0.94 | $3.1×10^{-6}$ | -0.98 | $1.6×10^{-6}$ |
| 3738 | SH3PXD2B | -1.09 | $3.1×10^{-6}$ | -0.58 | 0.001 |
| 3739 | PPFIA1 | -0.69 | $3.1×10^{-6}$ | -0.67 | $3.0×10^{-4}$ |
| 3740 | MAPK10 | -1.84 | $3.1×10^{-6}$ | -1.00 | 0.005 |
| 3741 | TMEM26-AS1 | 2.21 | $3.1×10^{-6}$ | 1.48 | 0.029 |
| 3742 | PCGF6 | -0.82 | $3.1×10^{-6}$ | -0.85 | $1.2×10^{-4}$ |
| 3743 | GSS | 0.49 | $3.1×10^{-6}$ | 0.26 | 0.016 |
| 3744 | PLAG1 | -0.90 | $3.1×10^{-6}$ | -1.13 | $9.2×10^{-5}$ |
| 3745 | CYB561A3 | 0.56 | $3.1×10^{-6}$ | 0.30 | $5.8×10^{-4}$ |
| 3746 | TIMM23 | -0.78 | $3.1×10^{-6}$ | -0.65 | $1.8×10^{-5}$ |
| 3747 | LHX6 | 2.61 | $3.2×10^{-6}$ | 2.86 | $2.3×10^{-4}$ |

| Rank | Gene identifier | Versus all log2FC | Versus all q value | Versus healthy log2FC | Versus healthy q value |
| --- | --- | --- | --- | --- | --- |
| 3748 | CHSY1 | -0.56 | $3.2×10^{-6}$ | -0.47 | $7.9×10^{-4}$ |
| 3749 | ATP5PF | 0.41 | $3.2×10^{-6}$ | 0.34 | $7.5×10^{-4}$ |
| 3750 | RPS13 | 0.50 | $3.2×10^{-6}$ | 0.42 | $4.3×10^{-4}$ |
| 3751 | FAM218A | 1.01 | $3.2×10^{-6}$ | 0.66 | 0.022 |
| 3752 | RPS15 | 0.48 | $3.2×10^{-6}$ | 0.47 | $1.8×10^{-4}$ |
| 3753 | MBTD1 | -0.70 | $3.2×10^{-6}$ | -0.44 | 0.013 |
| 3754 | ACVR1 | -0.72 | $3.2×10^{-6}$ | -0.73 | $2.1×10^{-6}$ |
| 3755 | EXOC4 | -0.72 | $3.2×10^{-6}$ | -1.00 | $4.7×10^{-6}$ |
| 3756 | TIMM29 | 0.39 | $3.3×10^{-6}$ | 0.44 | $3.8×10^{-4}$ |
| 3757 | NBPF12 | -0.84 | $3.3×10^{-6}$ | -0.73 | 0.001 |
| 3758 | THAP7 | 0.65 | $3.3×10^{-6}$ | 0.34 | 0.003 |
| 3759 | NOTCH2 | -0.97 | $3.3×10^{-6}$ | -0.64 | $8.2×10^{-5}$ |
| 3760 | ENSG00000272482.1 | 2.23 | $3.3×10^{-6}$ | 2.47 | $8.9×10^{-4}$ |
| 3761 | CLOCK | -0.75 | $3.3×10^{-6}$ | -0.99 | $4.0×10^{-5}$ |
| 3762 | ENSG00000287119.1 | 2.36 | $3.3×10^{-6}$ | 2.65 | 0.001 |
| 3763 | KLHL18 | 0.37 | $3.4×10^{-6}$ | 0.47 | $1.6×10^{-5}$ |
| 3764 | LINC00842 | 1.92 | $3.4×10^{-6}$ | 2.26 | 0.004 |
| 3765 | MFSD8 | -0.67 | $3.4×10^{-6}$ | -0.50 | $2.8×10^{-4}$ |
| 3766 | YPEL2 | -0.56 | $3.4×10^{-6}$ | -0.44 | $3.5×10^{-4}$ |
| 3767 | BASP1 | -0.84 | $3.4×10^{-6}$ | -0.64 | $9.2×10^{-5}$ |
| 3768 | UNC50 | 0.41 | $3.5×10^{-6}$ | 0.49 | $3.5×10^{-5}$ |
| 3769 | BEX2 | 3.36 | $3.5×10^{-6}$ | 4.26 | $1.1×10^{-4}$ |
| 3770 | TELO2 | -0.59 | $3.5×10^{-6}$ | -0.76 | $1.5×10^{-6}$ |
| 3771 | C5ORF24 | 0.53 | $3.5×10^{-6}$ | 0.36 | $5.6×10^{-4}$ |
| 3772 | ENSG00000287236.1 | 2.35 | $3.5×10^{-6}$ | 2.15 | 0.004 |
| 3773 | TRMT1 | 0.64 | $3.5×10^{-6}$ | 0.70 | $3.9×10^{-4}$ |
| 3774 | ENSG00000224635.2 | 1.83 | $3.5×10^{-6}$ | 2.53 | 0.005 |
| 3775 | DPP7 | 0.38 | $3.5×10^{-6}$ | 0.30 | 0.003 |
| 3776 | CCNY | -0.52 | $3.5×10^{-6}$ | -0.69 | $1.4×10^{-6}$ |
| 3777 | SLC38A9 | -0.88 | $3.5×10^{-6}$ | -0.55 | 0.011 |
| 3778 | ENSG00000214248.2 | 1.51 | $3.5×10^{-6}$ | 2.10 | $1.2×10^{-4}$ |
| 3779 | BANF1 | 0.38 | $3.5×10^{-6}$ | 0.30 | 0.003 |
| 3780 | LINC00612 | 2.55 | $3.5×10^{-6}$ | 2.73 | 0.008 |
| 3781 | RRAS2 | -0.76 | $3.6×10^{-6}$ | -0.92 | $1.5×10^{-6}$ |
| 3782 | ANKRD9 | 0.56 | $3.6×10^{-6}$ | 0.56 | 0.001 |
| 3783 | NUP88 | -0.78 | $3.6×10^{-6}$ | -0.67 | $2.3×10^{-5}$ |
| 3784 | LINC02856 | 2.22 | $3.6×10^{-6}$ | 2.76 | $1.2×10^{-4}$ |
| 3785 | NPAS1 | 1.54 | $3.6×10^{-6}$ | 1.35 | $2.2×10^{-5}$ |
| 3786 | MYT1L | 1.64 | $3.6×10^{-6}$ | 2.16 | $7.1×10^{-4}$ |
| 3787 | DNAAF10 | -0.60 | $3.6×10^{-6}$ | -0.57 | $5.7×10^{-4}$ |
| 3788 | ENSG00000265702.2 | 2.54 | $3.6×10^{-6}$ | 3.65 | $4.3×10^{-5}$ |
| 3789 | DDX50 | -0.55 | $3.6×10^{-6}$ | -0.70 | $1.1×10^{-4}$ |
| 3790 | UQCC3 | 0.67 | $3.6×10^{-6}$ | 0.40 | 0.005 |
| 3791 | RPL36 | 0.53 | $3.6×10^{-6}$ | 0.66 | $1.5×10^{-4}$ |
| 3792 | CDC37 | 0.36 | $3.7×10^{-6}$ | 0.38 | 0.008 |
| 3793 | BMS1P23 | 0.60 | $3.7×10^{-6}$ | 0.40 | $7.5×10^{-4}$ |
| 3794 | JUND | 0.83 | $3.7×10^{-6}$ | 0.56 | $4.2×10^{-4}$ |
| 3795 | ENSG00000248636.7 | -2.32 | $3.7×10^{-6}$ | -1.96 | $9.6×10^{-4}$ |
| 3796 | ENSG00000279019.1 | 2.52 | $3.7×10^{-6}$ | 3.15 | 0.007 |
| 3797 | ITIH1 | 2.62 | $3.7×10^{-6}$ | 1.71 | 0.014 |

| Rank | Gene identifier | Versus all log2FC | Versus all q value | Versus healthy log2FC | Versus healthy q value |
|---|---|---|---|---|---|
| 3798 | ZNF836 | -0.72 | $3.7×10^{-6}$ | -0.74 | $5.0×10^{-4}$ |
| 3799 | NUP133 | -0.72 | $3.7×10^{-6}$ | -1.04 | $1.7×10^{-5}$ |
| 3800 | SLC22A20P | 1.57 | $3.7×10^{-6}$ | 1.92 | $6.9×10^{-4}$ |
| 3801 | TRDMT1 | -0.91 | $3.7×10^{-6}$ | -1.18 | $7.8×10^{-6}$ |
| 3802 | FGF16 | 2.53 | $3.7×10^{-6}$ | 3.54 | $2.0×10^{-6}$ |
| 3803 | SEC23B | -0.43 | $3.7×10^{-6}$ | -0.38 | 0.001 |
| 3804 | CSTB | 0.36 | $3.8×10^{-6}$ | 0.29 | 0.008 |
| 3805 | ENSG00000266313.2 | 2.57 | $3.8×10^{-6}$ | 2.21 | 0.005 |
| 3806 | HHIP-AS1 | 1.84 | $3.8×10^{-6}$ | 1.31 | 0.003 |
| 3807 | STXBP6 | -0.99 | $3.8×10^{-6}$ | -1.53 | $6.3×10^{-6}$ |
| 3808 | SBSN | 0.73 | $3.8×10^{-6}$ | 0.61 | $6.4×10^{-4}$ |
| 3809 | AGFG1 | -0.78 | $3.8×10^{-6}$ | -0.72 | $3.8×10^{-6}$ |
| 3810 | EBNA1BP2 | 0.91 | $3.8×10^{-6}$ | 0.73 | 0.001 |
| 3811 | PTDSS1 | 0.48 | $3.8×10^{-6}$ | 0.30 | 0.004 |
| 3812 | DNMBP | -0.83 | $3.8×10^{-6}$ | -0.61 | $4.1×10^{-5}$ |
| 3813 | ENSG00000266865.7 | 1.04 | $3.8×10^{-6}$ | 1.05 | 0.002 |
| 3814 | RAB39B | 1.90 | $3.9×10^{-6}$ | 1.76 | $4.3×10^{-4}$ |
| 3815 | LINC01480 | 1.71 | $3.9×10^{-6}$ | 1.83 | 0.005 |
| 3816 | ENSG00000288966.1 | 2.30 | $3.9×10^{-6}$ | 3.18 | $7.2×10^{-4}$ |
| 3817 | FGF5 | -0.90 | $3.9×10^{-6}$ | -0.68 | $3.2×10^{-4}$ |
| 3818 | LIMD1-AS1 | 1.60 | $3.9×10^{-6}$ | 1.74 | 0.001 |
| 3819 | FAHD2A | 0.71 | $3.9×10^{-6}$ | 0.61 | $2.9×10^{-6}$ |
| 3820 | ENSG00000224413.1 | 1.38 | $3.9×10^{-6}$ | 1.87 | $1.2×10^{-4}$ |
| 3821 | CPEB1-AS1 | 1.19 | $3.9×10^{-6}$ | 1.43 | 0.005 |
| 3822 | ZNF462 | -1.04 | $3.9×10^{-6}$ | -0.66 | 0.002 |
| 3823 | ENSG00000289293.1 | -1.22 | $4.0×10^{-6}$ | -0.73 | 0.023 |
| 3824 | GXYLT1 | 0.67 | $4.0×10^{-6}$ | 0.49 | $4.1×10^{-5}$ |
| 3825 | R3HDM2 | -0.67 | $4.0×10^{-6}$ | -0.92 | $1.5×10^{-5}$ |
| 3826 | PDCD4 | -0.95 | $4.0×10^{-6}$ | -1.06 | $1.0×10^{-4}$ |
| 3827 | ENSG00000278954.1 | 2.74 | $4.0×10^{-6}$ | 3.48 | $1.2×10^{-4}$ |
| 3828 | ENSG00000261067.7 | 0.79 | $4.0×10^{-6}$ | 0.92 | $6.7×10^{-4}$ |
| 3829 | PLK5 | 2.35 | $4.0×10^{-6}$ | 3.12 | $6.4×10^{-4}$ |
| 3830 | PCNX1 | -1.28 | $4.0×10^{-6}$ | -0.83 | 0.001 |
| 3831 | SERBP1 | -0.37 | $4.0×10^{-6}$ | -0.51 | $1.1×10^{-6}$ |
| 3832 | ZNF397 | 0.64 | $4.1×10^{-6}$ | 0.46 | $2.3×10^{-4}$ |
| 3833 | ENSG00000236814.1 | 2.24 | $4.1×10^{-6}$ | 2.42 | 0.002 |
| 3834 | GGA1 | 0.84 | $4.1×10^{-6}$ | 0.59 | $2.6×10^{-6}$ |
| 3835 | PGAP1 | -0.99 | $4.1×10^{-6}$ | -0.55 | 0.001 |
| 3836 | PRELID1 | 0.58 | $4.1×10^{-6}$ | 0.56 | 0.006 |
| 3837 | ENSG00000229180.8 | -0.72 | $4.1×10^{-6}$ | -0.47 | $2.8×10^{-4}$ |
| 3838 | CASP8AP2 | -0.74 | $4.1×10^{-6}$ | -0.75 | $8.8×10^{-5}$ |
| 3839 | PPP1R3G | 1.20 | $4.1×10^{-6}$ | 0.39 | 0.004 |
| 3840 | APOBR | 1.56 | $4.1×10^{-6}$ | 2.12 | $2.1×10^{-4}$ |
| 3841 | HHEX | 1.05 | $4.1×10^{-6}$ | 1.14 | 0.007 |
| 3842 | ENSG00000279196.1 | 0.82 | $4.1×10^{-6}$ | 1.05 | $3.8×10^{-4}$ |
| 3843 | TXNIP | -0.83 | $4.1×10^{-6}$ | -0.67 | 0.002 |
| 3844 | GPC1 | 0.53 | $4.1×10^{-6}$ | 0.37 | 0.002 |
| 3845 | IST1 | -0.81 | $4.1×10^{-6}$ | -0.42 | $2.5×10^{-4}$ |
| 3846 | ENSG00000274565.1 | 1.33 | $4.1×10^{-6}$ | 1.20 | $1.0×10^{-4}$ |
| 3847 | C1ORF162 | 1.81 | $4.1×10^{-6}$ | 2.12 | 0.011 |

| Rank | Gene identifier | Versus all log2FC | Versus all q value | Versus healthy log2FC | Versus healthy q value |
|---|---|---|---|---|---|
| 3848 | FAM149B1 | -0.64 | $4.1×10^{-6}$ | -0.94 | $1.1×10^{-5}$ |
| 3849 | WDR44 | -0.94 | $4.2×10^{-6}$ | -0.75 | $4.9×10^{-4}$ |
| 3850 | NKIRAS2 | 0.57 | $4.2×10^{-6}$ | 0.84 | $2.6×10^{-6}$ |
| 3851 | MAP2K2 | -0.47 | $4.2×10^{-6}$ | -0.47 | $4.3×10^{-6}$ |
| 3852 | TCHH | 1.56 | $4.2×10^{-6}$ | 1.25 | 0.014 |
| 3853 | GET3 | 0.37 | $4.2×10^{-6}$ | 0.32 | 0.005 |
| 3854 | CACNA1C-AS2 | 2.55 | $4.2×10^{-6}$ | 2.79 | $1.2×10^{-4}$ |
| 3855 | ENSG00000289311.1 | 1.60 | $4.2×10^{-6}$ | 1.39 | 0.009 |
| 3856 | DHRS12 | 0.82 | $4.2×10^{-6}$ | 0.50 | 0.008 |
| 3857 | PPOX | 0.73 | $4.2×10^{-6}$ | 0.36 | 0.003 |
| 3858 | ENSG00000223751.2 | 1.38 | $4.3×10^{-6}$ | 0.99 | 0.008 |
| 3859 | ALMS1 | -0.89 | $4.3×10^{-6}$ | -0.80 | $8.6×10^{-4}$ |
| 3860 | LARP1 | -0.45 | $4.3×10^{-6}$ | -0.50 | $4.1×10^{-5}$ |
| 3861 | ENSG00000279088.1 | 0.74 | $4.3×10^{-6}$ | 1.02 | $3.5×10^{-5}$ |
| 3862 | FGF7 | -1.14 | $4.3×10^{-6}$ | -0.57 | 0.05 |
| 3863 | THY1 | 0.60 | $4.3×10^{-6}$ | 0.47 | $3.9×10^{-6}$ |
| 3864 | CEP85L | -0.70 | $4.3×10^{-6}$ | -0.93 | $7.9×10^{-6}$ |
| 3865 | WDR91 | 0.79 | $4.3×10^{-6}$ | 0.53 | $5.1×10^{-5}$ |
| 3866 | HEATR3-AS1 | 2.14 | $4.3×10^{-6}$ | 2.62 | $4.6×10^{-5}$ |
| 3867 | CDK6 | -1.33 | $4.3×10^{-6}$ | -1.10 | $2.6×10^{-5}$ |
| 3868 | NUFIP1 | -0.70 | $4.4×10^{-6}$ | -0.54 | $3.2×10^{-4}$ |
| 3869 | DHRS9 | 2.63 | $4.4×10^{-6}$ | 3.73 | $3.4×10^{-5}$ |
| 3870 | ACSS1 | -0.99 | $4.4×10^{-6}$ | -0.97 | $5.5×10^{-6}$ |
| 3871 | ATP5MF | 0.41 | $4.4×10^{-6}$ | 0.49 | $2.8×10^{-5}$ |
| 3872 | PAQR5-DT | 2.00 | $4.4×10^{-6}$ | 2.32 | $7.5×10^{-4}$ |
| 3873 | F12 | 1.94 | $4.4×10^{-6}$ | 1.26 | 0.003 |
| 3874 | GNB1L | -0.94 | $4.4×10^{-6}$ | -1.31 | $7.3×10^{-7}$ |
| 3875 | DYNLT5 | 1.23 | $4.4×10^{-6}$ | 0.84 | 0.009 |
| 3876 | MRPL37 | 0.46 | $4.4×10^{-6}$ | 0.25 | 0.018 |
| 3877 | RPS26 | 0.55 | $4.4×10^{-6}$ | 0.33 | 0.007 |
| 3878 | ZNF66 | -1.22 | $4.4×10^{-6}$ | -1.05 | 0.013 |
| 3879 | TCEAL3 | 0.83 | $4.4×10^{-6}$ | 0.59 | $1.8×10^{-5}$ |
| 3880 | EVI5 | -0.97 | $4.4×10^{-6}$ | -1.26 | $2.6×10^{-5}$ |
| 3881 | FCER1G | 2.14 | $4.4×10^{-6}$ | 3.53 | 0.001 |
| 3882 | ENSG00000286113.1 | 2.45 | $4.4×10^{-6}$ | 3.09 | 0.002 |
| 3883 | ZNF485 | 1.12 | $4.4×10^{-6}$ | 0.78 | 0.002 |
| 3884 | FKBP9P1 | 2.00 | $4.4×10^{-6}$ | 2.32 | 0.003 |
| 3885 | ENSG00000289532.1 | 2.01 | $4.4×10^{-6}$ | 2.00 | 0.012 |
| 3886 | USP3 | -0.59 | $4.5×10^{-6}$ | -0.69 | $3.6×10^{-5}$ |
| 3887 | PKD1P6 | -1.17 | $4.5×10^{-6}$ | -0.54 | $4.9×10^{-4}$ |
| 3888 | PPM1H | 0.98 | $4.5×10^{-6}$ | 1.22 | $2.6×10^{-5}$ |
| 3889 | SLC22A18 | 0.86 | $4.5×10^{-6}$ | 0.55 | $2.1×10^{-4}$ |
| 3890 | RPTOR | -0.88 | $4.5×10^{-6}$ | -0.92 | $1.7×10^{-6}$ |
| 3891 | HSPA14 | -0.60 | $4.5×10^{-6}$ | -0.70 | $1.4×10^{-4}$ |
| 3892 | BLMH | -0.87 | $4.5×10^{-6}$ | -1.00 | $4.9×10^{-6}$ |
| 3893 | ELOB | 0.48 | $4.6×10^{-6}$ | 0.41 | 0.01 |
| 3894 | DPY19L3-DT | 1.13 | $4.6×10^{-6}$ | 0.98 | 0.028 |
| 3895 | CERS2 | 0.40 | $4.6×10^{-6}$ | 0.29 | $3.6×10^{-4}$ |
| 3896 | NKAP | 0.52 | $4.6×10^{-6}$ | 0.40 | 0.003 |
| 3897 | ENSG00000261068.2 | 1.79 | $4.6×10^{-6}$ | 1.08 | 0.023 |

| Rank | Gene identifier | Versus all log2FC | Versus all q value | Versus healthy log2FC | Versus healthy q value |
| --- | --- | --- | --- | --- | --- |
| 3898 | SIMC1 | -0.61 | $4.6×10^{-6}$ | -0.74 | $1.4×10^{-4}$ |
| 3899 | LINC00867 | 2.21 | $4.6×10^{-6}$ | 2.75 | $1.1×10^{-4}$ |
| 3900 | ENSG00000288924.1 | -1.14 | $4.6×10^{-6}$ | -1.41 | $1.3×10^{-4}$ |
| 3901 | LINC01089 | 0.86 | $4.6×10^{-6}$ | 0.90 | $1.9×10^{-4}$ |
| 3902 | ZFP37 | 0.78 | $4.6×10^{-6}$ | 0.36 | 0.033 |
| 3903 | SRSF5 | 0.40 | $4.6×10^{-6}$ | 0.55 | $4.0×10^{-7}$ |
| 3904 | RBPMS | -0.58 | $4.7×10^{-6}$ | -0.43 | $3.9×10^{-4}$ |
| 3905 | UST | -0.67 | $4.7×10^{-6}$ | -0.59 | $1.3×10^{-4}$ |
| 3906 | WWP1-AS1 | 2.20 | $4.7×10^{-6}$ | 2.40 | 0.009 |
| 3907 | BAG5 | 0.31 | $4.7×10^{-6}$ | 0.33 | $2.6×10^{-4}$ |
| 3908 | EIF4ENIF1 | -0.75 | $4.8×10^{-6}$ | -0.68 | $4.1×10^{-5}$ |
| 3909 | SETD9 | 0.70 | $4.8×10^{-6}$ | 0.69 | 0.003 |
| 3910 | MIR4527HG | -2.31 | $4.8×10^{-6}$ | -1.69 | 0.029 |
| 3911 | MRPL41 | 0.55 | $4.8×10^{-6}$ | 0.32 | 0.025 |
| 3912 | INSR | -0.87 | $4.8×10^{-6}$ | -1.14 | $4.9×10^{-5}$ |
| 3913 | CALCRL | 1.11 | $4.8×10^{-6}$ | 1.04 | 0.002 |
| 3914 | ENSG00000269444.1 | 2.30 | $4.8×10^{-6}$ | 2.81 | $3.0×10^{-4}$ |
| 3915 | YPEL3 | 1.28 | $4.9×10^{-6}$ | 0.83 | $3.0×10^{-7}$ |
| 3916 | SNORD100 | 2.12 | $4.9×10^{-6}$ | 2.88 | $1.0×10^{-4}$ |
| 3917 | NRAP | 1.69 | $4.9×10^{-6}$ | 1.91 | 0.035 |
| 3918 | LINC00574 | 1.89 | $4.9×10^{-6}$ | 0.75 | 0.018 |
| 3919 | ZSWIM2 | 2.45 | $4.9×10^{-6}$ | 1.65 | 0.059 |
| 3920 | GPX8 | 0.74 | $4.9×10^{-6}$ | 0.49 | $1.8×10^{-5}$ |
| 3921 | AP2A2 | -0.59 | $4.9×10^{-6}$ | -0.82 | $3.2×10^{-6}$ |
| 3922 | USP53 | -0.70 | $4.9×10^{-6}$ | -0.86 | $6.5×10^{-5}$ |
| 3923 | LRFN4 | 0.72 | $5.0×10^{-6}$ | 0.40 | 0.005 |
| 3924 | ENSG00000275457.1 | 0.84 | $5.0×10^{-6}$ | 1.29 | $7.5×10^{-5}$ |
| 3925 | ALAD | 0.84 | $5.0×10^{-6}$ | 0.40 | $1.6×10^{-5}$ |
| 3926 | OPA1 | -0.60 | $5.0×10^{-6}$ | -0.92 | $9.9×10^{-6}$ |
| 3927 | CHCHD4 | 0.89 | $5.0×10^{-6}$ | 1.29 | $3.7×10^{-6}$ |
| 3928 | WDR83 | 0.80 | $5.1×10^{-6}$ | 0.37 | 0.002 |
| 3929 | ENSG00000270083.1 | 2.28 | $5.1×10^{-6}$ | 2.44 | 0.003 |
| 3930 | IP6K2 | 0.39 | $5.1×10^{-6}$ | 0.51 | $4.3×10^{-5}$ |
| 3931 | PCCA | -0.91 | $5.1×10^{-6}$ | -1.17 | $3.9×10^{-5}$ |
| 3932 | RANBP9 | -0.60 | $5.1×10^{-6}$ | -0.78 | $1.2×10^{-4}$ |
| 3933 | ENSG00000269068.1 | 2.40 | $5.1×10^{-6}$ | 2.09 | 0.013 |
| 3934 | ZNRF1 | -0.53 | $5.1×10^{-6}$ | -0.61 | $1.4×10^{-4}$ |
| 3935 | CEBPG | 1.53 | $5.1×10^{-6}$ | 1.78 | $3.0×10^{-7}$ |
| 3936 | BYSL | 1.13 | $5.1×10^{-6}$ | 1.33 | $8.6×10^{-6}$ |
| 3937 | ENSG00000286288.1 | 1.89 | $5.1×10^{-6}$ | 2.21 | 0.004 |
| 3938 | PHF21A | -1.05 | $5.1×10^{-6}$ | -0.80 | $1.0×10^{-4}$ |
| 3939 | SLC26A11 | -0.63 | $5.1×10^{-6}$ | -0.29 | 0.05 |
| 3940 | TMPOP2 | 2.37 | $5.2×10^{-6}$ | 3.16 | $1.4×10^{-4}$ |
| 3941 | OST4 | 0.48 | $5.2×10^{-6}$ | 0.48 | $7.5×10^{-4}$ |
| 3942 | EVI2A | 2.62 | $5.2×10^{-6}$ | 1.37 | $8.1×10^{-6}$ |
| 3943 | CYREN | 0.73 | $5.2×10^{-6}$ | 0.44 | $4.9×10^{-5}$ |
| 3944 | ZNF84 | -0.56 | $5.2×10^{-6}$ | -0.53 | $3.3×10^{-4}$ |
| 3945 | GRAMD2A | 2.25 | $5.2×10^{-6}$ | 3.25 | $1.1×10^{-4}$ |
| 3946 | ELMO3 | 1.19 | $5.2×10^{-6}$ | 1.43 | 0.004 |
| 3947 | SSH2 | -1.42 | $5.2×10^{-6}$ | -1.23 | $1.1×10^{-6}$ |

| Rank | Gene identifier | Versus all log2FC | Versus all q value | Versus healthy log2FC | Versus healthy q value |
| --- | --- | --- | --- | --- | --- |
| 3948 | ZNF274 | -0.76 | $5.2×10^{-6}$ | -0.38 | $2.3×10^{-4}$ |
| 3949 | RFFL | -0.69 | $5.2×10^{-6}$ | -0.74 | $7.9×10^{-6}$ |
| 3950 | NBPF19 | -1.13 | $5.3×10^{-6}$ | -0.80 | $7.9×10^{-5}$ |
| 3951 | TRIM68 | 0.96 | $5.3×10^{-6}$ | 1.00 | $6.3×10^{-7}$ |
| 3952 | RIN2 | -0.80 | $5.3×10^{-6}$ | -0.56 | 0.002 |
| 3953 | RAPSN | 1.89 | $5.3×10^{-6}$ | 1.58 | 0.027 |
| 3954 | SNHG30 | 0.78 | $5.3×10^{-6}$ | 0.97 | $8.3×10^{-5}$ |
| 3955 | RICTOR | -1.40 | $5.3×10^{-6}$ | -0.87 | $7.0×10^{-5}$ |
| 3956 | ZSCAN4 | 2.63 | $5.3×10^{-6}$ | 2.31 | 0.011 |
| 3957 | ENSG00000253698.1 | 2.05 | $5.3×10^{-6}$ | 2.02 | 0.002 |
| 3958 | ORC3 | -0.68 | $5.4×10^{-6}$ | -0.79 | $1.8×10^{-4}$ |
| 3959 | NUFIP2 | -0.95 | $5.4×10^{-6}$ | -0.56 | 0.004 |
| 3960 | ENSG00000283064.1 | 2.31 | $5.4×10^{-6}$ | 2.52 | $3.5×10^{-4}$ |
| 3961 | LINC00469 | 2.21 | $5.4×10^{-6}$ | 1.87 | 0.051 |
| 3962 | ENSG00000289544.1 | 2.08 | $5.5×10^{-6}$ | 2.30 | $3.7×10^{-4}$ |
| 3963 | HCST | 1.49 | $5.5×10^{-6}$ | 1.76 | $6.2×10^{-4}$ |
| 3964 | ZNF646 | 0.54 | $5.5×10^{-6}$ | 0.81 | $7.8×10^{-7}$ |
| 3965 | PRSS30P | 1.63 | $5.5×10^{-6}$ | 1.56 | 0.002 |
| 3966 | ENSG00000272885.1 | -2.21 | $5.5×10^{-6}$ | -2.71 | 0.002 |
| 3967 | ENSG00000253284.2 | 2.19 | $5.5×10^{-6}$ | 2.02 | $7.2×10^{-4}$ |
| 3968 | MRPL35 | 0.41 | $5.5×10^{-6}$ | 0.35 | $3.1×10^{-4}$ |
| 3969 | FAM133A | 2.43 | $5.5×10^{-6}$ | 1.26 | 0.09 |
| 3970 | RHBDD3 | 0.77 | $5.5×10^{-6}$ | 0.97 | $9.4×10^{-5}$ |
| 3971 | SLC4A5 | -1.63 | $5.5×10^{-6}$ | -1.16 | 0.011 |
| 3972 | HSPA4 | -0.65 | $5.5×10^{-6}$ | -0.46 | $1.6×10^{-4}$ |
| 3973 | EGLN2 | 0.50 | $5.5×10^{-6}$ | 0.36 | $7.7×10^{-4}$ |
| 3974 | SAMD13 | 1.76 | $5.6×10^{-6}$ | 1.07 | 0.002 |
| 3975 | MRPL23 | 0.52 | $5.6×10^{-6}$ | 0.34 | 0.018 |
| 3976 | ENSG00000260597.1 | 1.07 | $5.6×10^{-6}$ | 1.27 | $9.0×10^{-5}$ |
| 3977 | C5AR2 | 1.95 | $5.6×10^{-6}$ | 2.21 | $9.5×10^{-4}$ |
| 3978 | SEMA7A | 0.90 | $5.7×10^{-6}$ | 0.96 | $7.4×10^{-4}$ |
| 3979 | ARMC12 | 1.96 | $5.7×10^{-6}$ | 1.50 | 0.02 |
| 3980 | CCDC62 | 1.73 | $5.7×10^{-6}$ | 1.93 | $7.7×10^{-4}$ |
| 3981 | ENSG00000286193.3 | 1.57 | $5.7×10^{-6}$ | 1.15 | 0.023 |
| 3982 | ENSG00000248596.8 | 2.88 | $5.7×10^{-6}$ | 5.08 | $3.3×10^{-6}$ |
| 3983 | EPB41L2 | -0.74 | $5.7×10^{-6}$ | -0.45 | $1.8×10^{-4}$ |
| 3984 | ENSG00000272275.1 | 1.97 | $5.8×10^{-6}$ | 3.57 | $5.2×10^{-5}$ |
| 3985 | SEMA6C | 1.03 | $5.8×10^{-6}$ | 0.74 | $2.4×10^{-5}$ |
| 3986 | MPHOSPH9 | -0.82 | $5.9×10^{-6}$ | -0.98 | $2.6×10^{-5}$ |
| 3987 | ENSG00000224525.2 | 2.68 | $5.9×10^{-6}$ | 3.20 | $7.0×10^{-4}$ |
| 3988 | ZW10 | -0.47 | $5.9×10^{-6}$ | -0.63 | $1.6×10^{-4}$ |
| 3989 | LINC00707 | 1.70 | $5.9×10^{-6}$ | 2.93 | $1.6×10^{-6}$ |
| 3990 | BMPR1A | -1.13 | $6.0×10^{-6}$ | -1.15 | $2.8×10^{-5}$ |
| 3991 | PHTF1 | -0.79 | $6.0×10^{-6}$ | -0.83 | $6.6×10^{-5}$ |
| 3992 | ATXN7 | -1.19 | $6.0×10^{-6}$ | -0.54 | 0.002 |
| 3993 | PGS1 | -0.60 | $6.0×10^{-6}$ | -0.21 | 0.16 |
| 3994 | RPS17 | 0.57 | $6.0×10^{-6}$ | 0.48 | $4.4×10^{-4}$ |
| 3995 | VMO1 | 1.82 | $6.0×10^{-6}$ | 2.27 | 0.003 |
| 3996 | HNRNPK | -0.69 | $6.1×10^{-6}$ | -0.50 | $7.8×10^{-6}$ |
| 3997 | METTL2A | -0.41 | $6.1×10^{-6}$ | -0.45 | $9.6×10^{-4}$ |

| Rank | Gene identifier | Versus all log2FC | Versus all q value | Versus healthy log2FC | Versus healthy q value |
|---|---|---|---|---|---|
| 3998 | ZFYVE1 | -0.40 | $6.1×10^{-6}$ | -0.52 | $2.5×10^{-5}$ |
| 3999 | CTSH | 0.97 | $6.1×10^{-6}$ | 0.56 | 0.013 |
| 4000 | ENSG00000273308.1 | 2.44 | $6.1×10^{-6}$ | 1.87 | 0.058 |
| 4001 | GPATCH1 | -0.58 | $6.1×10^{-6}$ | -0.71 | $8.8×10^{-5}$ |
| 4002 | PTBP1 | -0.53 | $6.1×10^{-6}$ | -0.44 | $5.1×10^{-5}$ |
| 4003 | CCDC177 | 2.54 | $6.1×10^{-6}$ | 3.99 | $7.8×10^{-7}$ |
| 4004 | FAM200A | 0.52 | $6.1×10^{-6}$ | 0.45 | $9.5×10^{-4}$ |
| 4005 | CDC42EP2 | -1.09 | $6.1×10^{-6}$ | -0.52 | 0.007 |
| 4006 | MAPK6 | -1.05 | $6.2×10^{-6}$ | -0.89 | $5.1×10^{-5}$ |
| 4007 | E2F1 | 1.28 | $6.2×10^{-6}$ | 0.62 | 0.001 |
| 4008 | PDXDC1 | -0.45 | $6.2×10^{-6}$ | -0.48 | $1.5×10^{-4}$ |
| 4009 | ENSG00000220685.3 | -2.35 | $6.2×10^{-6}$ | -1.55 | 0.047 |
| 4010 | ZC3H7B | -0.39 | $6.2×10^{-6}$ | -0.39 | $1.3×10^{-5}$ |
| 4011 | ENSG00000271937.1 | 2.45 | $6.2×10^{-6}$ | 2.94 | 0.001 |
| 4012 | CCL28 | 1.30 | $6.3×10^{-6}$ | 1.02 | $2.0×10^{-5}$ |
| 4013 | HCRT | 2.25 | $6.3×10^{-6}$ | 2.49 | 0.013 |
| 4014 | SFTPB | 1.44 | $6.3×10^{-6}$ | 0.83 | 0.049 |
| 4015 | NUMA1 | -0.74 | $6.3×10^{-6}$ | -0.81 | $4.3×10^{-6}$ |
| 4016 | NCOR2 | -0.55 | $6.3×10^{-6}$ | -0.62 | $1.3×10^{-5}$ |
| 4017 | ENSG00000289515.1 | 1.38 | $6.3×10^{-6}$ | 0.98 | 0.001 |
| 4018 | ZNF316 | 0.39 | $6.4×10^{-6}$ | 0.54 | $1.1×10^{-4}$ |
| 4019 | PPP4R2 | -0.78 | $6.4×10^{-6}$ | -0.53 | $2.1×10^{-5}$ |
| 4020 | SLC41A3-AS1 | 1.95 | $6.4×10^{-6}$ | 1.05 | 0.017 |
| 4021 | ZNF674 | -0.98 | $6.4×10^{-6}$ | -0.85 | $8.8×10^{-4}$ |
| 4022 | CTBP1-DT | -0.97 | $6.4×10^{-6}$ | -1.36 | $4.1×10^{-7}$ |
| 4023 | ENSG00000243176.7 | 0.94 | $6.4×10^{-6}$ | 1.29 | $5.1×10^{-4}$ |
| 4024 | MBTPS2 | -0.37 | $6.5×10^{-6}$ | -0.39 | $1.2×10^{-4}$ |
| 4025 | FCF1 | -0.73 | $6.5×10^{-6}$ | -0.63 | $8.5×10^{-6}$ |
| 4026 | CEP350 | -1.00 | $6.5×10^{-6}$ | -0.77 | $4.6×10^{-4}$ |
| 4027 | TBC1D26 | 2.18 | $6.5×10^{-6}$ | 2.35 | 0.006 |
| 4028 | CDKL5 | -0.84 | $6.5×10^{-6}$ | -0.56 | 0.005 |
| 4029 | DHRS3 | 1.86 | $6.5×10^{-6}$ | 2.59 | $7.2×10^{-6}$ |
| 4030 | ATP6V0E2 | 0.99 | $6.5×10^{-6}$ | 0.37 | 0.005 |
| 4031 | DDX11-AS1 | 2.23 | $6.5×10^{-6}$ | 2.41 | 0.004 |
| 4032 | SMIM10 | 1.12 | $6.5×10^{-6}$ | 0.35 | 0.016 |
| 4033 | WWTR1-AS1 | 1.70 | $6.5×10^{-6}$ | 2.83 | $2.8×10^{-4}$ |
| 4034 | ENSG00000279799.1 | 2.02 | $6.5×10^{-6}$ | 1.69 | 0.008 |
| 4035 | MUSK | 1.46 | $6.6×10^{-6}$ | 1.59 | $6.2×10^{-4}$ |
| 4036 | BACH1 | -1.04 | $6.6×10^{-6}$ | -0.76 | $1.4×10^{-5}$ |
| 4037 | TMEM237 | 0.62 | $6.6×10^{-6}$ | 0.41 | 0.014 |
| 4038 | CGB7 | 1.79 | $6.6×10^{-6}$ | 2.87 | $1.5×10^{-4}$ |
| 4039 | ENSG00000267288.2 | 1.52 | $6.6×10^{-6}$ | 1.41 | $5.2×10^{-5}$ |
| 4040 | MAP3K13 | 0.44 | $6.6×10^{-6}$ | 0.46 | $6.0×10^{-5}$ |
| 4041 | CSNK1G3 | -0.41 | $6.6×10^{-6}$ | -0.52 | $4.3×10^{-4}$ |
| 4042 | SMPD1 | 0.68 | $6.6×10^{-6}$ | 0.49 | $1.1×10^{-4}$ |
| 4043 | NBPF9 | -0.66 | $6.7×10^{-6}$ | -0.35 | 0.012 |
| 4044 | RNASEK | 0.55 | $6.7×10^{-6}$ | 0.89 | $4.2×10^{-6}$ |
| 4045 | LAT2 | 1.22 | $6.7×10^{-6}$ | 1.89 | 0.001 |
| 4046 | CNOT7 | -0.48 | $6.7×10^{-6}$ | -0.59 | $8.6×10^{-6}$ |
| 4047 | SQSTM1 | -1.39 | $6.7×10^{-6}$ | -1.06 | $1.7×10^{-6}$ |

| Rank | Gene identifier | Versus all log2FC | Versus all q value | Versus healthy log2FC | Versus healthy q value |
| --- | --- | --- | --- | --- | --- |
| 4048 | DDX46 | -0.57 | $6.7×10^{-6}$ | -0.82 | $1.2×10^{-5}$ |
| 4049 | TM9SF3 | -0.32 | $6.8×10^{-6}$ | -0.23 | $9.2×10^{-4}$ |
| 4050 | IFT88 | -0.75 | $6.8×10^{-6}$ | -0.97 | $7.3×10^{-6}$ |
| 4051 | IPO8 | -0.73 | $6.8×10^{-6}$ | -1.05 | $3.4×10^{-5}$ |
| 4052 | OPHN1 | -1.03 | $6.8×10^{-6}$ | -1.25 | $2.7×10^{-5}$ |
| 4053 | HTATSF1P2 | 0.74 | $6.8×10^{-6}$ | 0.33 | 0.036 |
| 4054 | ACSL3 | -1.18 | $6.8×10^{-6}$ | -0.80 | $5.1×10^{-6}$ |
| 4055 | ATG3 | -0.46 | $6.9×10^{-6}$ | -0.42 | $2.1×10^{-4}$ |
| 4056 | FNBP1P1 | 0.71 | $6.9×10^{-6}$ | 0.80 | 0.01 |
| 4057 | PLCXD2 | 1.93 | $6.9×10^{-6}$ | 2.51 | $6.9×10^{-6}$ |
| 4058 | SPRYD7 | 0.56 | $6.9×10^{-6}$ | 0.30 | 0.005 |
| 4059 | C6ORF223 | 2.58 | $6.9×10^{-6}$ | 2.96 | $3.7×10^{-4}$ |
| 4060 | GSK3A | 0.38 | $6.9×10^{-6}$ | 0.32 | 0.001 |
| 4061 | HTR1D | 2.34 | $6.9×10^{-6}$ | 3.03 | $3.8×10^{-5}$ |
| 4062 | NFXL1 | -0.62 | $6.9×10^{-6}$ | -0.51 | $9.5×10^{-4}$ |
| 4063 | PRRC1 | -0.62 | $6.9×10^{-6}$ | -0.82 | $9.1×10^{-7}$ |
| 4064 | ENSG00000205236.6 | 2.73 | $6.9×10^{-6}$ | 3.41 | 0.002 |
| 4065 | GEMIN7-AS1 | 0.89 | $6.9×10^{-6}$ | 1.01 | 0.006 |
| 4066 | ATG16L2 | 1.02 | $6.9×10^{-6}$ | 1.12 | $1.3×10^{-6}$ |
| 4067 | MFSD5 | 0.85 | $6.9×10^{-6}$ | 0.69 | $2.4×10^{-4}$ |
| 4068 | C3ORF80 | 2.07 | $7.0×10^{-6}$ | 1.06 | 0.092 |
| 4069 | YES1 | -0.92 | $7.0×10^{-6}$ | -0.64 | $1.1×10^{-4}$ |
| 4070 | TOE1 | 0.56 | $7.0×10^{-6}$ | 0.76 | $2.2×10^{-4}$ |
| 4071 | SCAMP1 | -0.79 | $7.0×10^{-6}$ | -0.76 | $4.9×10^{-6}$ |
| 4072 | DDX1 | -0.53 | $7.0×10^{-6}$ | -0.58 | $4.7×10^{-7}$ |
| 4073 | GPX1P1 | 0.66 | $7.0×10^{-6}$ | 0.44 | 0.013 |
| 4074 | RBM4B | 0.82 | $7.0×10^{-6}$ | 0.37 | $8.1×10^{-4}$ |
| 4075 | GPN1 | 0.37 | $7.0×10^{-6}$ | 0.19 | 0.032 |
| 4076 | FTOP1 | 1.75 | $7.0×10^{-6}$ | 1.35 | 0.098 |
| 4077 | SLC4A7 | -1.03 | $7.0×10^{-6}$ | -1.04 | $3.0×10^{-5}$ |
| 4078 | B3GALT9 | -0.75 | $7.1×10^{-6}$ | -0.95 | $4.6×10^{-5}$ |
| 4079 | AP4S1 | -0.68 | $7.1×10^{-6}$ | -0.83 | $8.6×10^{-5}$ |
| 4080 | EEF1AKMT1 | 0.67 | $7.1×10^{-6}$ | 0.48 | $3.9×10^{-4}$ |
| 4081 | IWS1 | -0.38 | $7.1×10^{-6}$ | -0.33 | 0.004 |
| 4082 | MCOLN1 | 0.73 | $7.1×10^{-6}$ | 0.54 | 0.001 |
| 4083 | SLC25A35 | 0.99 | $7.1×10^{-6}$ | 0.58 | 0.003 |
| 4084 | ENSG00000255835.1 | 3.18 | $7.1×10^{-6}$ | 4.00 | 0.003 |
| 4085 | SERTAD3 | 0.50 | $7.1×10^{-6}$ | 0.51 | $7.8×10^{-4}$ |
| 4086 | ENSG00000243024.7 | 1.66 | $7.2×10^{-6}$ | 1.61 | $2.6×10^{-4}$ |
| 4087 | RENO1 | 1.08 | $7.2×10^{-6}$ | 1.61 | $5.3×10^{-5}$ |
| 4088 | RPS5 | 0.46 | $7.2×10^{-6}$ | 0.30 | 0.023 |
| 4089 | STK35 | 0.45 | $7.2×10^{-6}$ | 0.52 | $1.7×10^{-5}$ |
| 4090 | SAMD5 | 1.36 | $7.2×10^{-6}$ | 1.54 | $7.6×10^{-8}$ |
| 4091 | MRPL20-DT | 0.85 | $7.2×10^{-6}$ | 1.08 | $4.1×10^{-4}$ |
| 4092 | B4GALT2 | 0.51 | $7.3×10^{-6}$ | 0.21 | 0.03 |
| 4093 | ATP5F1E | 0.45 | $7.3×10^{-6}$ | 0.66 | $1.5×10^{-5}$ |
| 4094 | FAM199X | -0.48 | $7.3×10^{-6}$ | -0.42 | 0.004 |
| 4095 | ZDHHC8 | 0.57 | $7.3×10^{-6}$ | 0.38 | $1.7×10^{-4}$ |
| 4096 | FBXW5 | 0.57 | $7.3×10^{-6}$ | 0.43 | 0.002 |
| 4097 | FOXK1 | -0.56 | $7.3×10^{-6}$ | -0.59 | $1.2×10^{-4}$ |

| Rank | Gene identifier | Versus all log2FC | Versus all q value | Versus healthy log2FC | Versus healthy q value |
|---|---|---|---|---|---|
| 4098 | ENSG00000228527.1 | 2.15 | $7.3×10^{-6}$ | 2.68 | $2.3×10^{-4}$ |
| 4099 | IL1A | 3.64 | $7.3×10^{-6}$ | 7.15 | $6.0×10^{-7}$ |
| 4100 | RPAP1 | 0.38 | $7.4×10^{-6}$ | 0.36 | 0.005 |
| 4101 | ENSG00000272990.1 | 1.94 | $7.4×10^{-6}$ | 1.55 | 0.004 |
| 4102 | TNFRSF21 | -0.89 | $7.4×10^{-6}$ | -1.15 | $2.5×10^{-6}$ |
| 4103 | IL6ST | -0.47 | $7.4×10^{-6}$ | -0.57 | $2.5×10^{-5}$ |
| 4104 | ZMYND10 | 1.80 | $7.4×10^{-6}$ | 0.99 | 0.002 |
| 4105 | IVL | 2.04 | $7.5×10^{-6}$ | 1.98 | 0.032 |
| 4106 | AAMP | 0.35 | $7.5×10^{-6}$ | 0.35 | 0.01 |
| 4107 | MT-ATP8 | 1.12 | $7.5×10^{-6}$ | 1.29 | $1.3×10^{-6}$ |
| 4108 | ENSG00000170089.16 | 0.64 | $7.5×10^{-6}$ | 0.40 | 0.004 |
| 4109 | ZDHHC14 | -0.97 | $7.6×10^{-6}$ | -0.75 | $8.3×10^{-5}$ |
| 4110 | ZFYVE16 | -0.62 | $7.6×10^{-6}$ | -0.40 | 0.012 |
| 4111 | SIPA1L3 | -0.75 | $7.6×10^{-6}$ | -0.73 | $3.4×10^{-6}$ |
| 4112 | GOLGA6C | 2.78 | $7.6×10^{-6}$ | 4.34 | $4.2×10^{-6}$ |
| 4113 | PPP4R1 | -0.67 | $7.7×10^{-6}$ | -0.76 | $4.3×10^{-6}$ |
| 4114 | NECTIN3 | -0.66 | $7.7×10^{-6}$ | -0.75 | $6.1×10^{-6}$ |
| 4115 | PRDX5 | 0.66 | $7.7×10^{-6}$ | 0.35 | 0.005 |
| 4116 | SELENOW | 0.54 | $7.8×10^{-6}$ | 0.27 | 0.002 |
| 4117 | ENSG00000241770.1 | 2.34 | $7.8×10^{-6}$ | 2.43 | 0.002 |
| 4118 | CADPS2 | -1.42 | $7.8×10^{-6}$ | -1.58 | $1.4×10^{-6}$ |
| 4119 | C1GALT1C1L | 1.74 | $7.8×10^{-6}$ | 1.84 | $3.5×10^{-4}$ |
| 4120 | TEX264 | 0.53 | $7.9×10^{-6}$ | 0.49 | $1.4×10^{-4}$ |
| 4121 | SH2D1A | 2.41 | $7.9×10^{-6}$ | 2.77 | 0.005 |
| 4122 | POU2AF1 | 2.05 | $7.9×10^{-6}$ | 2.61 | $1.1×10^{-4}$ |
| 4123 | SNX24 | -0.61 | $7.9×10^{-6}$ | -0.48 | 0.003 |
| 4124 | GINS1 | -0.91 | $7.9×10^{-6}$ | -1.00 | $8.8×10^{-6}$ |
| 4125 | NCBP1 | -0.50 | $8.0×10^{-6}$ | -0.72 | $3.8×10^{-6}$ |
| 4126 | ENSG00000288809.1 | 2.42 | $8.0×10^{-6}$ | 1.99 | 0.026 |
| 4127 | FAM20C | -1.07 | $8.0×10^{-6}$ | -1.17 | $1.8×10^{-7}$ |
| 4128 | ANKIB1 | -1.24 | $8.0×10^{-6}$ | -0.93 | $3.5×10^{-5}$ |
| 4129 | ENSG00000233264.2 | 2.40 | $8.0×10^{-6}$ | 3.14 | $1.7×10^{-5}$ |
| 4130 | LINC00703 | 2.15 | $8.1×10^{-6}$ | 2.39 | $1.6×10^{-4}$ |
| 4131 | ENSG00000257524.6 | 0.86 | $8.2×10^{-6}$ | 1.30 | $2.8×10^{-5}$ |
| 4132 | FAM182A | 1.59 | $8.2×10^{-6}$ | 1.52 | 0.006 |
| 4133 | GSTP1 | 0.48 | $8.2×10^{-6}$ | 0.31 | 0.007 |
| 4134 | ENSG00000279145.2 | 1.86 | $8.3×10^{-6}$ | 1.16 | 0.014 |
| 4135 | KCNG1 | 2.43 | $8.3×10^{-6}$ | 3.61 | $5.6×10^{-6}$ |
| 4136 | SURF4 | 0.39 | $8.3×10^{-6}$ | 0.22 | 0.008 |
| 4137 | LCORL | -1.04 | $8.3×10^{-6}$ | -1.08 | $2.0×10^{-5}$ |
| 4138 | GRAMD1B | -1.05 | $8.4×10^{-6}$ | -0.87 | $3.3×10^{-4}$ |
| 4139 | ENSG00000266086.3 | 1.85 | $8.4×10^{-6}$ | 1.44 | $2.5×10^{-5}$ |
| 4140 | ENSG00000259362.2 | 2.08 | $8.4×10^{-6}$ | 2.63 | $1.1×10^{-4}$ |
| 4141 | DERPC | -0.83 | $8.4×10^{-6}$ | -0.81 | $3.9×10^{-4}$ |
| 4142 | LINC01960 | 1.59 | $8.4×10^{-6}$ | 2.35 | $2.1×10^{-4}$ |
| 4143 | LPAR4 | 1.59 | $8.4×10^{-6}$ | 1.75 | 0.001 |
| 4144 | PTPN9 | -0.68 | $8.4×10^{-6}$ | -0.80 | $7.7×10^{-5}$ |
| 4145 | WNT4 | 2.87 | $8.5×10^{-6}$ | 5.03 | $4.5×10^{-6}$ |
| 4146 | RUFY2 | -0.62 | $8.5×10^{-6}$ | -0.75 | $9.3×10^{-5}$ |
| 4147 | DCLRE1C | -0.82 | $8.5×10^{-6}$ | -0.86 | $2.7×10^{-5}$ |

| Rank | Gene identifier | Versus all log2FC | Versus all q value | Versus healthy log2FC | Versus healthy q value |
| --- | --- | --- | --- | --- | --- |
| 4148 | NSFL1C | -0.45 | $8.6×10^{-6}$ | -0.33 | 0.003 |
| 4149 | PHF8 | -0.74 | $8.6×10^{-6}$ | -0.47 | 0.004 |
| 4150 | PWP1 | -0.64 | $8.7×10^{-6}$ | -0.76 | $2.8×10^{-6}$ |
| 4151 | UBE2B | -1.22 | $8.7×10^{-6}$ | -0.85 | $2.7×10^{-5}$ |
| 4152 | NUP85 | -0.73 | $8.7×10^{-6}$ | -1.05 | $4.4×10^{-6}$ |
| 4153 | NDUFAF7 | -0.55 | $8.7×10^{-6}$ | -0.61 | 0.003 |
| 4154 | NDUFS8 | 0.46 | $8.7×10^{-6}$ | 0.19 | 0.09 |
| 4155 | NR2C2AP | 1.15 | $8.8×10^{-6}$ | 1.12 | $2.9×10^{-4}$ |
| 4156 | RNF121 | -0.45 | $8.8×10^{-6}$ | -0.36 | 0.002 |
| 4157 | MIER2 | -0.57 | $8.8×10^{-6}$ | -0.58 | $8.0×10^{-6}$ |
| 4158 | ENSG00000224790.3 | 1.57 | $8.9×10^{-6}$ | 1.93 | 0.002 |
| 4159 | RBM19 | -0.88 | $8.9×10^{-6}$ | -0.53 | $1.2×10^{-5}$ |
| 4160 | MMP19 | 0.77 | $8.9×10^{-6}$ | 1.02 | $1.3×10^{-6}$ |
| 4161 | FOS | 1.89 | $8.9×10^{-6}$ | 2.63 | $3.2×10^{-4}$ |
| 4162 | R3HCC1L | -0.82 | $8.9×10^{-6}$ | -0.45 | $2.9×10^{-4}$ |
| 4163 | HCG18 | -0.74 | $8.9×10^{-6}$ | -0.47 | $8.1×10^{-4}$ |
| 4164 | SLC10A6 | 1.82 | $8.9×10^{-6}$ | 1.30 | $2.0×10^{-4}$ |
| 4165 | CCAR2 | -0.50 | $9.0×10^{-6}$ | -0.62 | $4.0×10^{-7}$ |
| 4166 | VMP1 | -0.54 | $9.0×10^{-6}$ | -0.23 | 0.004 |
| 4167 | FUT8 | -0.80 | $9.0×10^{-6}$ | -1.11 | $8.0×10^{-6}$ |
| 4168 | AMMECR1 | -0.93 | $9.0×10^{-6}$ | -0.80 | $3.8×10^{-6}$ |
| 4169 | ENSG00000271943.3 | 0.89 | $9.0×10^{-6}$ | 0.65 | $4.3×10^{-6}$ |
| 4170 | TMOD4 | 1.62 | $9.1×10^{-6}$ | 3.14 | $7.8×10^{-5}$ |
| 4171 | ENSG00000289047.1 | 0.91 | $9.1×10^{-6}$ | 0.39 | 0.01 |
| 4172 | MTND4P12 | 0.86 | $9.1×10^{-6}$ | 0.87 | $2.2×10^{-5}$ |
| 4173 | OXSR1 | -0.58 | $9.1×10^{-6}$ | -0.32 | 0.001 |
| 4174 | SNTB1 | -1.04 | $9.1×10^{-6}$ | -1.42 | $1.7×10^{-6}$ |
| 4175 | RAP1B | -0.70 | $9.1×10^{-6}$ | -0.61 | $3.5×10^{-6}$ |
| 4176 | ENSG00000272343.1 | 2.49 | $9.1×10^{-6}$ | 2.83 | 0.003 |
| 4177 | PHLDB2 | -0.84 | $9.1×10^{-6}$ | -0.60 | 0.021 |
| 4178 | KIAA0825 | -1.20 | $9.1×10^{-6}$ | -1.31 | $1.3×10^{-5}$ |
| 4179 | ENSG00000283312.1 | 2.28 | $9.1×10^{-6}$ | 2.44 | 0.008 |
| 4180 | CYP3A4 | 2.39 | $9.1×10^{-6}$ | 2.41 | 0.006 |
| 4181 | ICMT | 0.82 | $9.1×10^{-6}$ | 0.33 | $4.1×10^{-4}$ |
| 4182 | TMEM9 | 0.92 | $9.2×10^{-6}$ | 0.71 | $2.3×10^{-5}$ |
| 4183 | FAM43B | 1.65 | $9.2×10^{-6}$ | 1.18 | 0.007 |
| 4184 | ENSG00000279306.1 | 2.30 | $9.2×10^{-6}$ | 3.42 | $3.3×10^{-5}$ |
| 4185 | IFT22 | 0.89 | $9.2×10^{-6}$ | 0.50 | 0.003 |
| 4186 | AP1S1 | 0.49 | $9.2×10^{-6}$ | 0.27 | 0.016 |
| 4187 | ENSG00000279204.1 | 1.25 | $9.2×10^{-6}$ | 1.00 | $6.2×10^{-4}$ |
| 4188 | KRT8P11 | 2.10 | $9.2×10^{-6}$ | 2.67 | $4.2×10^{-4}$ |
| 4189 | ENSG00000272221.1 | 1.73 | $9.3×10^{-6}$ | 2.75 | $3.9×10^{-5}$ |
| 4190 | GLMN | -0.72 | $9.3×10^{-6}$ | -0.96 | $1.5×10^{-5}$ |
| 4191 | RTCA-AS1 | 0.61 | $9.3×10^{-6}$ | 0.60 | 0.003 |
| 4192 | ENSG00000234537.1 | 2.35 | $9.3×10^{-6}$ | 1.65 | $7.1×10^{-5}$ |
| 4193 | ENSG00000267024.1 | 2.47 | $9.3×10^{-6}$ | 2.55 | 0.003 |
| 4194 | ENSG00000228510.2 | 2.25 | $9.3×10^{-6}$ | 2.29 | 0.002 |
| 4195 | ENSG00000237357.2 | 2.80 | $9.3×10^{-6}$ | 3.96 | $1.4×10^{-4}$ |
| 4196 | ENSG00000238280.2 | 2.33 | $9.3×10^{-6}$ | 2.70 | $9.2×10^{-5}$ |
| 4197 | SOD2-OT1 | 2.70 | $9.4×10^{-6}$ | 0.97 | 0.005 |

| Rank | Gene identifier | Versus all log2FC | Versus all q value | Versus healthy log2FC | Versus healthy q value |
|---|---|---|---|---|---|
| 4198 | SBK1 | 1.91 | $9.4×10^{-6}$ | 2.91 | $4.9×10^{-4}$ |
| 4199 | CASS4 | 1.95 | $9.4×10^{-6}$ | 2.67 | $7.3×10^{-4}$ |
| 4200 | SETDB2 | -0.90 | $9.4×10^{-6}$ | -0.60 | $1.4×10^{-4}$ |
| 4201 | PDCD6IPP2 | -0.91 | $9.4×10^{-6}$ | -0.56 | 0.166 |
| 4202 | FSIP1 | -1.15 | $9.4×10^{-6}$ | -0.85 | 0.01 |
| 4203 | POLR2D | 0.54 | $9.5×10^{-6}$ | 0.67 | $9.1×10^{-7}$ |
| 4204 | FCHSD2 | -0.65 | $9.5×10^{-6}$ | -0.89 | $9.4×10^{-6}$ |
| 4205 | TWIST1 | -1.19 | $9.5×10^{-6}$ | -1.17 | $5.5×10^{-6}$ |
| 4206 | TBP | -0.54 | $9.5×10^{-6}$ | -0.34 | 0.006 |
| 4207 | KDM5C | -0.65 | $9.6×10^{-6}$ | -0.34 | $7.3×10^{-4}$ |
| 4208 | RGS17 | -0.82 | $9.6×10^{-6}$ | -0.91 | $5.4×10^{-7}$ |
| 4209 | FZD7 | 0.84 | $9.7×10^{-6}$ | 0.70 | 0.007 |
| 4210 | NIBAN3 | 1.08 | $9.7×10^{-6}$ | 1.34 | 0.002 |
| 4211 | ATP23 | 1.10 | $9.7×10^{-6}$ | 0.39 | 0.008 |
| 4212 | FOXD3-AS1 | 2.45 | $9.7×10^{-6}$ | 3.40 | $4.5×10^{-6}$ |
| 4213 | ENSG00000284820.1 | 1.97 | $9.7×10^{-6}$ | 1.38 | $5.8×10^{-4}$ |
| 4214 | ENSG00000229915.1 | 2.60 | $9.7×10^{-6}$ | 3.33 | $3.6×10^{-4}$ |
| 4215 | POGLUT1 | 0.51 | $9.7×10^{-6}$ | 0.70 | $2.0×10^{-6}$ |
| 4216 | DOCK9 | -1.05 | $9.8×10^{-6}$ | -1.01 | $5.0×10^{-5}$ |
| 4217 | IMMP2L | -0.92 | $9.8×10^{-6}$ | -1.27 | $4.1×10^{-5}$ |
| 4218 | GNL3L | -0.65 | $9.8×10^{-6}$ | -0.62 | $1.6×10^{-4}$ |
| 4219 | ZCCHC8 | -0.61 | $9.8×10^{-6}$ | -0.39 | 0.003 |
| 4220 | TMEM131L | -0.71 | $9.9×10^{-6}$ | -0.89 | $2.1×10^{-5}$ |
| 4221 | SNX9 | -0.91 | $9.9×10^{-6}$ | -1.07 | $1.9×10^{-4}$ |
| 4222 | FIS1 | 0.53 | $9.9×10^{-6}$ | 0.33 | 0.003 |
| 4223 | PRIMPOL | -0.69 | $9.9×10^{-6}$ | -0.91 | $3.2×10^{-5}$ |
| 4224 | PGBD1 | 0.62 | $1.0×10^{-5}$ | 0.47 | $3.4×10^{-4}$ |
| 4225 | LAYN | 0.50 | $1.0×10^{-5}$ | 0.33 | $9.8×10^{-4}$ |
| 4226 | GPAA1 | 0.51 | $1.0×10^{-5}$ | 0.25 | 0.01 |
| 4227 | LRRIQ3 | 1.24 | $1.0×10^{-5}$ | 1.05 | $4.6×10^{-4}$ |
| 4228 | CETN3 | 0.55 | $1.0×10^{-5}$ | 0.38 | $9.0×10^{-4}$ |
| 4229 | H2AZ1 | 1.00 | $1.0×10^{-5}$ | 0.72 | $2.2×10^{-4}$ |
| 4230 | NRBP1 | -0.68 | $1.0×10^{-5}$ | -0.41 | $8.7×10^{-7}$ |
| 4231 | ENSG00000238005.5 | 1.83 | $1.0×10^{-5}$ | 3.61 | $1.4×10^{-4}$ |
| 4232 | ENSG00000289225.1 | 2.20 | $1.0×10^{-5}$ | 2.61 | 0.001 |
| 4233 | LINC01341 | 1.13 | $1.0×10^{-5}$ | 1.54 | $4.0×10^{-4}$ |
| 4234 | SP3 | -0.94 | $1.0×10^{-5}$ | -0.76 | $5.8×10^{-6}$ |
| 4235 | ENC1 | 1.32 | $1.0×10^{-5}$ | 1.86 | $1.5×10^{-7}$ |
| 4236 | ENSG00000183889.12 | -0.87 | $1.0×10^{-5}$ | -0.42 | $1.6×10^{-4}$ |
| 4237 | ENSG00000261168.1 | 2.01 | $1.0×10^{-5}$ | 2.50 | 0.002 |
| 4238 | LTBP1 | -0.54 | $1.0×10^{-5}$ | -0.48 | 0.001 |
| 4239 | H2AZ2P1 | 2.11 | $1.1×10^{-5}$ | 2.06 | 0.003 |
| 4240 | NSRP1 | -0.83 | $1.1×10^{-5}$ | -0.49 | $5.7×10^{-5}$ |
| 4241 | PCDH9 | 1.31 | $1.1×10^{-5}$ | 1.52 | $1.6×10^{-8}$ |
| 4242 | MYG1-AS1 | 0.61 | $1.1×10^{-5}$ | 0.68 | 0.004 |
| 4243 | MT1A | 1.26 | $1.1×10^{-5}$ | 1.58 | 0.008 |
| 4244 | FBXW7 | 0.64 | $1.1×10^{-5}$ | 0.57 | 0.001 |
| 4245 | FOSL2 | -0.99 | $1.1×10^{-5}$ | -0.43 | 0.033 |
| 4246 | TMEM95 | 2.23 | $1.1×10^{-5}$ | 2.85 | $3.8×10^{-4}$ |
| 4247 | C11ORF96 | 2.55 | $1.1×10^{-5}$ | 3.85 | $1.4×10^{-7}$ |

| Rank | Gene identifier | Versus all log2FC | Versus all q value | Versus healthy log2FC | Versus healthy q value |
| --- | --- | --- | --- | --- | --- |
| 4248 | TRMT112 | 0.40 | $1.1×10^{-5}$ | 0.20 | 0.086 |
| 4249 | TUBA5P | 2.27 | $1.1×10^{-5}$ | 2.91 | $1.2×10^{-4}$ |
| 4250 | ARHGEF10L | -1.39 | $1.1×10^{-5}$ | -1.35 | $7.0×10^{-6}$ |
| 4251 | STARD8 | 0.82 | $1.1×10^{-5}$ | 1.14 | $1.7×10^{-5}$ |
| 4252 | CKLF | 0.44 | $1.1×10^{-5}$ | 0.29 | 0.041 |
| 4253 | PSMC3IP | 0.71 | $1.1×10^{-5}$ | 0.46 | 0.029 |
| 4254 | ATG2B | -0.84 | $1.1×10^{-5}$ | -1.15 | $7.7×10^{-5}$ |
| 4255 | C3ORF52 | 2.25 | $1.1×10^{-5}$ | 3.88 | $8.5×10^{-6}$ |
| 4256 | RUSC2 | 0.61 | $1.1×10^{-5}$ | 0.58 | $5.5×10^{-6}$ |
| 4257 | LYPLAL1 | -0.72 | $1.1×10^{-5}$ | -0.84 | $2.5×10^{-6}$ |
| 4258 | CACNA2D1 | -0.63 | $1.1×10^{-5}$ | -0.84 | $6.8×10^{-6}$ |
| 4259 | TMTC1 | -0.88 | $1.1×10^{-5}$ | -0.69 | 0.004 |
| 4260 | ZNF829 | -0.77 | $1.1×10^{-5}$ | -0.52 | 0.003 |
| 4261 | SLC10A5 | 2.06 | $1.1×10^{-5}$ | 1.88 | 0.01 |
| 4262 | FAHD1 | 0.50 | $1.1×10^{-5}$ | 0.34 | 0.005 |
| 4263 | KLF3 | -0.89 | $1.1×10^{-5}$ | -0.75 | $6.0×10^{-6}$ |
| 4264 | SDCBP | -0.98 | $1.1×10^{-5}$ | -0.65 | $1.5×10^{-4}$ |
| 4265 | HAUS2 | -0.46 | $1.1×10^{-5}$ | -0.59 | $1.2×10^{-5}$ |
| 4266 | ENSG00000225335.3 | 1.79 | $1.1×10^{-5}$ | 3.07 | $7.9×10^{-4}$ |
| 4267 | COX19 | 0.98 | $1.1×10^{-5}$ | 1.51 | $7.0×10^{-8}$ |
| 4268 | PROB1 | 0.82 | $1.1×10^{-5}$ | 1.18 | $8.8×10^{-5}$ |
| 4269 | JARID2-DT | 2.38 | $1.1×10^{-5}$ | 1.85 | 0.022 |
| 4270 | SNORD99 | 2.20 | $1.1×10^{-5}$ | 2.43 | 0.004 |
| 4271 | ENSG00000274213.1 | 2.33 | $1.1×10^{-5}$ | 4.26 | $1.1×10^{-5}$ |
| 4272 | PSPHP1 | 0.86 | $1.1×10^{-5}$ | 0.77 | 0.007 |
| 4273 | NGDN | -0.65 | $1.1×10^{-5}$ | -0.37 | 0.002 |
| 4274 | ENSG00000289104.1 | 2.46 | $1.1×10^{-5}$ | 2.38 | 0.005 |
| 4275 | ELFN2 | 1.68 | $1.1×10^{-5}$ | 0.90 | 0.037 |
| 4276 | AGBL5 | 0.80 | $1.1×10^{-5}$ | 0.36 | $4.9×10^{-4}$ |
| 4277 | TP53RK-DT | 1.88 | $1.1×10^{-5}$ | 1.94 | 0.003 |
| 4278 | CMBL | 1.46 | $1.1×10^{-5}$ | 0.53 | $4.7×10^{-5}$ |
| 4279 | CD276 | -0.42 | $1.1×10^{-5}$ | -0.34 | $3.7×10^{-5}$ |
| 4280 | CAMKMT | -1.14 | $1.1×10^{-5}$ | -1.24 | $3.0×10^{-5}$ |
| 4281 | MIR3936HG | 1.24 | $1.1×10^{-5}$ | 1.14 | 0.013 |
| 4282 | FBXO17 | 0.58 | $1.1×10^{-5}$ | 0.29 | 0.004 |
| 4283 | LRCH2 | -1.00 | $1.1×10^{-5}$ | -0.63 | 0.001 |
| 4284 | PRCD | 0.83 | $1.1×10^{-5}$ | 0.92 | $6.2×10^{-4}$ |
| 4285 | LINC-PINT | -0.93 | $1.1×10^{-5}$ | -0.43 | 0.036 |
| 4286 | DTNBP1 | -0.83 | $1.1×10^{-5}$ | -0.78 | $5.1×10^{-5}$ |
| 4287 | RAB5IF | 0.63 | $1.1×10^{-5}$ | 0.90 | $7.7×10^{-5}$ |
| 4288 | TIMM21 | 1.47 | $1.1×10^{-5}$ | 0.71 | $1.6×10^{-4}$ |
| 4289 | NBPF14 | -0.96 | $1.1×10^{-5}$ | -0.56 | 0.002 |
| 4290 | TBC1D3P5 | 2.37 | $1.1×10^{-5}$ | 2.75 | 0.002 |
| 4291 | ZNF446 | 0.59 | $1.1×10^{-5}$ | 0.45 | $4.3×10^{-4}$ |
| 4292 | SBF2-AS1 | 1.44 | $1.1×10^{-5}$ | 1.48 | $2.8×10^{-7}$ |
| 4293 | DCAF7 | -0.54 | $1.2×10^{-5}$ | -0.29 | 0.011 |
| 4294 | PARD6G-AS1 | 0.85 | $1.2×10^{-5}$ | 0.48 | 0.056 |
| 4295 | MELK | -1.26 | $1.2×10^{-5}$ | -1.57 | $9.2×10^{-7}$ |
| 4296 | C6ORF132 | 0.93 | $1.2×10^{-5}$ | 0.54 | $4.5×10^{-5}$ |
| 4297 | DMXL1 | -0.71 | $1.2×10^{-5}$ | -0.94 | $7.6×10^{-4}$ |

| Rank | Gene identifier | Versus all log2FC | Versus all q value | Versus healthy log2FC | Versus healthy q value |
| --- | --- | --- | --- | --- | --- |
| 4298 | PHACTR2 | -0.64 | $1.2×10^{-5}$ | -0.68 | 0.001 |
| 4299 | ENSG00000272668.2 | 1.15 | $1.2×10^{-5}$ | 1.08 | $1.1×10^{-4}$ |
| 4300 | ZNF160 | -0.72 | $1.2×10^{-5}$ | -0.43 | 0.002 |
| 4301 | LRP2BP | 1.60 | $1.2×10^{-5}$ | 1.89 | 0.001 |
| 4302 | SAFB2 | -0.71 | $1.2×10^{-5}$ | -0.49 | $1.8×10^{-4}$ |
| 4303 | SRSF3 | -1.28 | $1.2×10^{-5}$ | -1.15 | $3.4×10^{-8}$ |
| 4304 | NEK7 | -0.55 | $1.2×10^{-5}$ | -0.43 | $8.9×10^{-5}$ |
| 4305 | RACGAP1 | -0.55 | $1.2×10^{-5}$ | -0.74 | $1.7×10^{-6}$ |
| 4306 | POLD3 | -0.82 | $1.2×10^{-5}$ | -0.78 | $6.6×10^{-5}$ |
| 4307 | ERLIN1 | 0.33 | $1.2×10^{-5}$ | 0.25 | 0.006 |
| 4308 | CDH5 | 2.67 | $1.2×10^{-5}$ | 2.86 | 0.003 |
| 4309 | ENSG00000273113.1 | 2.41 | $1.2×10^{-5}$ | 2.60 | $1.8×10^{-4}$ |
| 4310 | RCBTB1 | 0.40 | $1.2×10^{-5}$ | 0.27 | 0.002 |
| 4311 | CXCR4 | 3.21 | $1.2×10^{-5}$ | 5.64 | $3.8×10^{-5}$ |
| 4312 | KAT8 | 0.38 | $1.2×10^{-5}$ | 0.34 | $7.8×10^{-4}$ |
| 4313 | AGBL5-AS1 | 2.36 | $1.2×10^{-5}$ | 2.69 | 0.001 |
| 4314 | ENSG00000280351.2 | 0.93 | $1.2×10^{-5}$ | 0.87 | $1.8×10^{-4}$ |
| 4315 | E2F3 | -0.82 | $1.2×10^{-5}$ | -0.50 | $4.6×10^{-4}$ |
| 4316 | CCNP | 1.29 | $1.2×10^{-5}$ | 1.37 | 0.044 |
| 4317 | BABAM2 | -0.67 | $1.2×10^{-5}$ | -0.80 | $2.3×10^{-5}$ |
| 4318 | ENSG00000289558.1 | 1.90 | $1.2×10^{-5}$ | 1.85 | 0.002 |
| 4319 | ALG3 | 0.49 | $1.2×10^{-5}$ | 0.53 | $7.6×10^{-4}$ |
| 4320 | MDH1 | 0.46 | $1.2×10^{-5}$ | 0.18 | 0.043 |
| 4321 | ENSG00000288052.1 | 2.41 | $1.2×10^{-5}$ | 2.56 | 0.007 |
| 4322 | ACTN1 | -0.35 | $1.2×10^{-5}$ | -0.28 | $2.3×10^{-4}$ |
| 4323 | S100A11 | 0.65 | $1.2×10^{-5}$ | 0.80 | $8.2×10^{-6}$ |
| 4324 | RNF217 | -0.80 | $1.2×10^{-5}$ | -0.59 | 0.003 |
| 4325 | FBXL17 | -0.54 | $1.2×10^{-5}$ | -0.77 | $5.5×10^{-5}$ |
| 4326 | ZFP1 | 0.75 | $1.2×10^{-5}$ | 0.50 | $6.8×10^{-5}$ |
| 4327 | DHX57 | -0.56 | $1.2×10^{-5}$ | -0.74 | $9.6×10^{-5}$ |
| 4328 | ASCC3 | -0.76 | $1.2×10^{-5}$ | -1.09 | $1.4×10^{-5}$ |
| 4329 | PEX14 | -0.78 | $1.2×10^{-5}$ | -0.61 | $6.1×10^{-6}$ |
| 4330 | ZNF77 | 1.14 | $1.2×10^{-5}$ | 1.23 | $5.5×10^{-5}$ |
| 4331 | KIAA1143 | 0.55 | $1.2×10^{-5}$ | 0.30 | 0.003 |
| 4332 | CARD8-AS1 | 1.23 | $1.2×10^{-5}$ | 2.05 | $4.4×10^{-6}$ |
| 4333 | TRIM9 | 1.38 | $1.3×10^{-5}$ | 1.59 | $2.2×10^{-4}$ |
| 4334 | ARRB2 | 0.72 | $1.3×10^{-5}$ | 0.44 | 0.001 |
| 4335 | LMNA | -0.97 | $1.3×10^{-5}$ | -1.43 | $7.0×10^{-8}$ |
| 4336 | MKRN1 | -0.46 | $1.3×10^{-5}$ | -0.32 | $4.2×10^{-5}$ |
| 4337 | RND3 | -1.82 | $1.3×10^{-5}$ | -1.03 | $1.3×10^{-4}$ |
| 4338 | AOPEP | -1.06 | $1.3×10^{-5}$ | -0.56 | 0.003 |
| 4339 | TIMM10 | 0.62 | $1.3×10^{-5}$ | 0.63 | $8.6×10^{-4}$ |
| 4340 | ENSG00000261684.2 | 2.07 | $1.3×10^{-5}$ | 2.91 | $7.4×10^{-4}$ |
| 4341 | LRRC4 | 2.38 | $1.3×10^{-5}$ | 3.36 | $7.5×10^{-6}$ |
| 4342 | C20ORF204 | 1.72 | $1.3×10^{-5}$ | 1.68 | $2.6×10^{-4}$ |
| 4343 | DANCR | 1.97 | $1.3×10^{-5}$ | 1.35 | $1.7×10^{-7}$ |
| 4344 | SF3B4 | 0.60 | $1.3×10^{-5}$ | 0.86 | $2.5×10^{-5}$ |
| 4345 | PLS1 | 1.48 | $1.3×10^{-5}$ | 1.51 | $3.4×10^{-4}$ |
| 4346 | ITGB1 | 0.35 | $1.3×10^{-5}$ | 0.35 | $2.9×10^{-5}$ |
| 4347 | ENSG00000272341.1 | 1.61 | $1.3×10^{-5}$ | 1.04 | $4.4×10^{-5}$ |

| Rank | Gene identifier | Versus all log2FC | Versus all q value | Versus healthy log2FC | Versus healthy q value |
| --- | --- | --- | --- | --- | --- |
| 4348 | TMED3 | 0.68 | $1.3×10^{-5}$ | 0.36 | 0.013 |
| 4349 | UFSP1 | 0.72 | $1.3×10^{-5}$ | 0.98 | 0.002 |
| 4350 | IKBIP | 0.70 | $1.3×10^{-5}$ | 0.43 | $4.2×10^{-4}$ |
| 4351 | SULF2 | 1.51 | $1.3×10^{-5}$ | 1.40 | $5.9×10^{-4}$ |
| 4352 | CFAP299 | -1.22 | $1.3×10^{-5}$ | -0.69 | 0.011 |
| 4353 | NAV2 | -1.65 | $1.3×10^{-5}$ | -1.20 | $3.2×10^{-6}$ |
| 4354 | ENSG00000270001.1 | 2.06 | $1.3×10^{-5}$ | 3.58 | $6.0×10^{-5}$ |
| 4355 | CDC42SE2 | -0.51 | $1.3×10^{-5}$ | -0.32 | 0.013 |
| 4356 | GDE1 | 0.42 | $1.3×10^{-5}$ | 0.30 | 0.002 |
| 4357 | HPS3 | -0.57 | $1.3×10^{-5}$ | -0.59 | $2.5×10^{-4}$ |
| 4358 | CAB39 | -0.62 | $1.3×10^{-5}$ | -0.65 | $3.2×10^{-6}$ |
| 4359 | RASSF8-AS1 | 0.71 | $1.3×10^{-5}$ | 1.16 | $9.6×10^{-7}$ |
| 4360 | SCIRT | 1.56 | $1.3×10^{-5}$ | 2.15 | $4.9×10^{-4}$ |
| 4361 | ZNF26 | -0.90 | $1.3×10^{-5}$ | -0.73 | $2.2×10^{-4}$ |
| 4362 | ZKSCAN2-DT | 0.87 | $1.3×10^{-5}$ | 1.28 | 0.002 |
| 4363 | LRRK1 | -0.95 | $1.4×10^{-5}$ | -1.10 | $9.7×10^{-6}$ |
| 4364 | GPD1L | 1.05 | $1.4×10^{-5}$ | 0.42 | 0.001 |
| 4365 | NTF3 | 1.01 | $1.4×10^{-5}$ | 1.22 | 0.002 |
| 4366 | PRORP | -0.61 | $1.4×10^{-5}$ | -0.79 | $3.9×10^{-5}$ |
| 4367 | ENSG00000286340.2 | 1.69 | $1.4×10^{-5}$ | 0.89 | 0.012 |
| 4368 | IK | -0.28 | $1.4×10^{-5}$ | -0.24 | 0.002 |
| 4369 | FAM13C | 2.19 | $1.4×10^{-5}$ | 0.82 | 0.002 |
| 4370 | ZNF888 | 0.67 | $1.4×10^{-5}$ | 0.69 | $6.8×10^{-6}$ |
| 4371 | ENSG00000268403.2 | 1.12 | $1.4×10^{-5}$ | 1.31 | $1.8×10^{-4}$ |
| 4372 | GRIP1 | -3.42 | $1.4×10^{-5}$ | -0.87 | 0.276 |
| 4373 | ENSG00000274139.1 | 1.35 | $1.4×10^{-5}$ | 1.54 | 0.011 |
| 4374 | ENSG00000272501.1 | 0.84 | $1.4×10^{-5}$ | 0.76 | 0.009 |
| 4375 | RBM33 | -0.43 | $1.4×10^{-5}$ | -0.31 | 0.003 |
| 4376 | PLAC9 | 0.80 | $1.4×10^{-5}$ | 0.91 | $2.7×10^{-6}$ |
| 4377 | ENSG00000271874.1 | 2.33 | $1.4×10^{-5}$ | 3.27 | $7.1×10^{-5}$ |
| 4378 | NSMCE2 | -0.90 | $1.4×10^{-5}$ | -0.82 | $2.1×10^{-6}$ |
| 4379 | FEM1B | 0.33 | $1.4×10^{-5}$ | 0.26 | 0.002 |
| 4380 | TBC1D22A | -0.56 | $1.4×10^{-5}$ | -0.81 | $3.8×10^{-7}$ |
| 4381 | BCAM | 1.03 | $1.4×10^{-5}$ | 1.14 | $2.5×10^{-6}$ |
| 4382 | GNG8 | 1.83 | $1.4×10^{-5}$ | 2.38 | $1.4×10^{-4}$ |
| 4383 | ENSG00000279443.1 | 1.69 | $1.4×10^{-5}$ | 1.51 | 0.002 |
| 4384 | RCE1 | 0.48 | $1.4×10^{-5}$ | 0.47 | 0.004 |
| 4385 | SLC25A39 | 0.64 | $1.4×10^{-5}$ | 0.24 | 0.017 |
| 4386 | MTOR | -0.38 | $1.4×10^{-5}$ | -0.48 | $6.0×10^{-4}$ |
| 4387 | CPSF3 | -0.44 | $1.4×10^{-5}$ | -0.52 | $8.0×10^{-5}$ |
| 4388 | MIR1915HG | 1.35 | $1.4×10^{-5}$ | 0.68 | $2.0×10^{-5}$ |
| 4389 | ENSG00000234139.5 | 2.13 | $1.4×10^{-5}$ | 3.11 | $2.9×10^{-5}$ |
| 4390 | XBP1P1 | 2.51 | $1.5×10^{-5}$ | 2.57 | 0.002 |
| 4391 | ROM1 | 0.91 | $1.5×10^{-5}$ | 0.78 | $2.0×10^{-5}$ |
| 4392 | ZNF14 | -0.65 | $1.5×10^{-5}$ | -0.66 | 0.002 |
| 4393 | ACER2 | 1.27 | $1.5×10^{-5}$ | 1.25 | $1.9×10^{-5}$ |
| 4394 | UBC | -0.59 | $1.5×10^{-5}$ | -0.34 | 0.002 |
| 4395 | THAP9-AS1 | 0.87 | $1.5×10^{-5}$ | 1.33 | $3.8×10^{-7}$ |
| 4396 | DCTN3 | 0.51 | $1.5×10^{-5}$ | 0.31 | 0.002 |
| 4397 | APBB3 | 0.91 | $1.5×10^{-5}$ | 1.14 | $7.0×10^{-8}$ |

| Rank | Gene identifier | Versus all log2FC | Versus all q value | Versus healthy log2FC | Versus healthy q value |
| --- | --- | --- | --- | --- | --- |
| 4398 | ENSG00000276517.1 | -1.66 | $1.5×10^{-5}$ | -1.11 | 0.038 |
| 4399 | ZNF608 | -1.28 | $1.5×10^{-5}$ | -1.30 | $1.1×10^{-4}$ |
| 4400 | RTCA | -0.58 | $1.5×10^{-5}$ | -0.71 | $2.2×10^{-6}$ |
| 4401 | EPB41L4A-AS1 | 0.90 | $1.5×10^{-5}$ | 1.24 | $3.2×10^{-6}$ |
| 4402 | C17ORF114 | 1.38 | $1.5×10^{-5}$ | 1.01 | 0.044 |
| 4403 | MTUS1-DT | 1.97 | $1.5×10^{-5}$ | 2.31 | $9.5×10^{-4}$ |
| 4404 | ENSG00000268288.1 | 2.37 | $1.5×10^{-5}$ | 1.91 | 0.04 |
| 4405 | HIF1A-AS1 | 1.90 | $1.5×10^{-5}$ | 3.09 | $5.1×10^{-6}$ |
| 4406 | ENSG00000273565.1 | 2.50 | $1.5×10^{-5}$ | 3.39 | $3.9×10^{-5}$ |
| 4407 | MECP2 | -0.40 | $1.5×10^{-5}$ | -0.46 | $9.8×10^{-4}$ |
| 4408 | PLPPR5 | 2.50 | $1.5×10^{-5}$ | 2.92 | $9.9×10^{-5}$ |
| 4409 | C17ORF100 | 1.02 | $1.5×10^{-5}$ | 0.88 | $1.6×10^{-4}$ |
| 4410 | NUDT4 | -0.69 | $1.5×10^{-5}$ | -0.77 | $1.3×10^{-5}$ |
| 4411 | NPIPP1 | -1.13 | $1.5×10^{-5}$ | -0.52 | 0.002 |
| 4412 | CALCOCO2 | -0.94 | $1.5×10^{-5}$ | -0.68 | $9.1×10^{-6}$ |
| 4413 | DYNLRB2-AS1 | 2.38 | $1.5×10^{-5}$ | 4.18 | $2.6×10^{-5}$ |
| 4414 | TBC1D2 | 0.87 | $1.5×10^{-5}$ | 0.70 | $1.3×10^{-5}$ |
| 4415 | SRBD1 | -0.70 | $1.5×10^{-5}$ | -0.99 | $1.3×10^{-5}$ |
| 4416 | SWSAP1 | 0.79 | $1.5×10^{-5}$ | 0.86 | 0.002 |
| 4417 | H2BC21 | 1.37 | $1.5×10^{-5}$ | 2.26 | $8.3×10^{-8}$ |
| 4418 | WBP1 | 0.73 | $1.5×10^{-5}$ | 0.44 | $1.9×10^{-4}$ |
| 4419 | ZDHHC24 | 0.65 | $1.5×10^{-5}$ | 0.45 | 0.002 |
| 4420 | ENSG00000229178.1 | 1.87 | $1.5×10^{-5}$ | 2.31 | 0.001 |
| 4421 | EIF5A | 0.40 | $1.5×10^{-5}$ | 0.33 | 0.008 |
| 4422 | NOPCHAP1 | 0.90 | $1.5×10^{-5}$ | 1.44 | $2.7×10^{-7}$ |
| 4423 | PPP1R14A | 1.87 | $1.5×10^{-5}$ | 1.67 | 0.009 |
| 4424 | MRPL51 | 0.77 | $1.5×10^{-5}$ | 0.38 | 0.002 |
| 4425 | DDX59-AS1 | 2.71 | $1.5×10^{-5}$ | 3.40 | 0.002 |
| 4426 | RGS8 | 2.50 | $1.6×10^{-5}$ | 3.14 | $2.8×10^{-5}$ |
| 4427 | ENSG00000273102.2 | 1.83 | $1.6×10^{-5}$ | 2.00 | 0.003 |
| 4428 | VDAC3 | 0.47 | $1.6×10^{-5}$ | 0.20 | 0.007 |
| 4429 | RPL27 | 0.35 | $1.6×10^{-5}$ | 0.31 | 0.008 |
| 4430 | ESPL1 | -0.70 | $1.6×10^{-5}$ | -0.87 | $7.2×10^{-6}$ |
| 4431 | ZDHHC21 | -0.48 | $1.6×10^{-5}$ | -0.39 | 0.008 |
| 4432 | ACY1 | 1.01 | $1.6×10^{-5}$ | 0.43 | 0.002 |
| 4433 | PPDPF | 0.50 | $1.6×10^{-5}$ | 0.40 | $6.0×10^{-4}$ |
| 4434 | ZACN | 1.25 | $1.6×10^{-5}$ | 1.40 | 0.01 |
| 4435 | PPP1CB | -0.53 | $1.6×10^{-5}$ | -0.76 | $3.3×10^{-7}$ |
| 4436 | ENSG00000270828.1 | 2.23 | $1.6×10^{-5}$ | 3.00 | $3.1×10^{-4}$ |
| 4437 | ENSG00000269825.2 | -0.76 | $1.6×10^{-5}$ | -0.66 | 0.03 |
| 4438 | CLASP2 | -0.71 | $1.6×10^{-5}$ | -1.02 | $7.0×10^{-5}$ |
| 4439 | CSE1L-AS1 | 2.16 | $1.6×10^{-5}$ | 2.24 | 0.022 |
| 4440 | TRIM55 | 1.86 | $1.6×10^{-5}$ | 2.09 | 0.001 |
| 4441 | FAM161A | 0.71 | $1.6×10^{-5}$ | 0.39 | 0.006 |
| 4442 | CDC123 | -0.51 | $1.6×10^{-5}$ | -0.61 | $1.4×10^{-6}$ |
| 4443 | FMR1 | -1.46 | $1.6×10^{-5}$ | -0.89 | $4.3×10^{-5}$ |
| 4444 | RNGTT | -0.80 | $1.6×10^{-5}$ | -1.05 | $1.3×10^{-5}$ |
| 4445 | FAM118A | 0.42 | $1.6×10^{-5}$ | 0.64 | $9.2×10^{-6}$ |
| 4446 | LDAH | -0.58 | $1.6×10^{-5}$ | -0.70 | $3.9×10^{-5}$ |
| 4447 | ENSG00000231811.3 | 2.56 | $1.6×10^{-5}$ | 3.99 | $4.4×10^{-4}$ |

| Rank | Gene identifier | Versus all log2FC | Versus all q value | Versus healthy log2FC | Versus healthy q value |
|---|---|---|---|---|---|
| 4448 | ENSG00000286659.1 | 2.34 | $1.6×10^{-5}$ | 1.81 | 0.048 |
| 4449 | STRADB | -0.42 | $1.6×10^{-5}$ | -0.63 | $2.8×10^{-5}$ |
| 4450 | SATB1 | -0.92 | $1.6×10^{-5}$ | -1.00 | 0.001 |
| 4451 | CADM2 | -2.46 | $1.6×10^{-5}$ | -2.85 | 0.001 |
| 4452 | ENSG00000254974.1 | 2.08 | $1.6×10^{-5}$ | 1.40 | 0.203 |
| 4453 | TOPBP1 | -0.75 | $1.6×10^{-5}$ | -1.05 | $1.3×10^{-5}$ |
| 4454 | CYB5R1 | 0.41 | $1.6×10^{-5}$ | 0.25 | 0.008 |
| 4455 | HERC2P9 | -0.63 | $1.6×10^{-5}$ | -0.42 | 0.064 |
| 4456 | CIAO3 | 0.60 | $1.6×10^{-5}$ | 0.48 | $6.4×10^{-4}$ |
| 4457 | RCN2 | 0.89 | $1.6×10^{-5}$ | 0.40 | $7.5×10^{-5}$ |
| 4458 | CCDC17 | 1.08 | $1.6×10^{-5}$ | 1.22 | 0.022 |
| 4459 | VGLL3 | -1.05 | $1.6×10^{-5}$ | -1.35 | $5.5×10^{-6}$ |
| 4460 | TIA1 | -0.82 | $1.6×10^{-5}$ | -0.56 | $5.7×10^{-4}$ |
| 4461 | GGH | 0.58 | $1.6×10^{-5}$ | 0.45 | $2.4×10^{-4}$ |
| 4462 | CRYBG1 | -0.54 | $1.6×10^{-5}$ | -0.67 | $1.0×10^{-4}$ |
| 4463 | ZNF536 | -1.44 | $1.6×10^{-5}$ | -1.44 | $1.1×10^{-6}$ |
| 4464 | WWC3 | -0.57 | $1.7×10^{-5}$ | -0.62 | $4.2×10^{-5}$ |
| 4465 | PARP4 | -1.03 | $1.7×10^{-5}$ | -0.94 | $2.0×10^{-5}$ |
| 4466 | ENSG00000267122.1 | 2.65 | $1.7×10^{-5}$ | 3.18 | 0.008 |
| 4467 | STAU1 | -0.75 | $1.7×10^{-5}$ | -0.66 | $9.8×10^{-6}$ |
| 4468 | ENSG00000249199.2 | 2.14 | $1.7×10^{-5}$ | 1.85 | 0.056 |
| 4469 | ZNF675 | -0.98 | $1.7×10^{-5}$ | -1.03 | $5.0×10^{-4}$ |
| 4470 | MOCS2 | 0.89 | $1.7×10^{-5}$ | 0.40 | $6.0×10^{-5}$ |
| 4471 | PAPOLA-DT | 1.66 | $1.7×10^{-5}$ | 1.37 | 0.008 |
| 4472 | MARS2 | 1.00 | $1.7×10^{-5}$ | 1.28 | $1.3×10^{-5}$ |
| 4473 | GPATCH4 | 1.08 | $1.7×10^{-5}$ | 1.51 | $7.9×10^{-6}$ |
| 4474 | WASHC1 | 0.57 | $1.7×10^{-5}$ | 0.71 | $1.0×10^{-4}$ |
| 4475 | PUM3 | -0.82 | $1.7×10^{-5}$ | -0.54 | $2.0×10^{-4}$ |
| 4476 | ENSG00000267001.1 | 1.26 | $1.7×10^{-5}$ | 0.93 | 0.008 |
| 4477 | C18ORF21 | 0.50 | $1.7×10^{-5}$ | 0.62 | $8.3×10^{-5}$ |
| 4478 | PRMT1 | 0.56 | $1.7×10^{-5}$ | 0.38 | 0.002 |
| 4479 | TOR1AIP2 | -0.35 | $1.7×10^{-5}$ | -0.31 | 0.002 |
| 4480 | FAHD2CP | 1.18 | $1.7×10^{-5}$ | 0.71 | 0.007 |
| 4481 | ENSG00000279059.1 | 0.86 | $1.7×10^{-5}$ | 0.97 | $1.3×10^{-4}$ |
| 4482 | PPP4R1L | -0.52 | $1.7×10^{-5}$ | -0.34 | 0.012 |
| 4483 | ENSG00000287200.1 | 2.11 | $1.7×10^{-5}$ | 1.03 | $5.6×10^{-4}$ |
| 4484 | ENSG00000250318.1 | 1.33 | $1.7×10^{-5}$ | 1.03 | 0.002 |
| 4485 | ENSG00000286451.1 | 2.43 | $1.7×10^{-5}$ | 2.82 | 0.001 |
| 4486 | ALKBH4 | 0.74 | $1.7×10^{-5}$ | 0.49 | $2.5×10^{-4}$ |
| 4487 | CETN4P | 1.57 | $1.7×10^{-5}$ | 1.75 | 0.004 |
| 4488 | ENSG00000285847.2 | 2.26 | $1.7×10^{-5}$ | 2.33 | 0.003 |
| 4489 | FAIM2 | 1.88 | $1.7×10^{-5}$ | 1.02 | 0.001 |
| 4490 | PI4K2A | -0.61 | $1.7×10^{-5}$ | -0.49 | $1.6×10^{-4}$ |
| 4491 | TTC19 | -0.64 | $1.7×10^{-5}$ | -0.80 | $9.9×10^{-6}$ |
| 4492 | TOR1B | 0.56 | $1.7×10^{-5}$ | 0.59 | $1.1×10^{-4}$ |
| 4493 | PDE4DIPP6 | 2.21 | $1.7×10^{-5}$ | 2.08 | $4.5×10^{-4}$ |
| 4494 | CRYGS | 1.20 | $1.7×10^{-5}$ | 1.44 | 0.003 |
| 4495 | AP3D1 | -0.33 | $1.7×10^{-5}$ | -0.43 | $6.8×10^{-7}$ |
| 4496 | HSD11B1L | 0.95 | $1.7×10^{-5}$ | 0.48 | $7.1×10^{-4}$ |
| 4497 | ZNF576 | 0.59 | $1.7×10^{-5}$ | 0.52 | 0.002 |

| Rank | Gene identifier | Versus all log2FC | Versus all q value | Versus healthy log2FC | Versus healthy q value |
| --- | --- | --- | --- | --- | --- |
| 4498 | SLC25A5-AS1 | 1.42 | $1.7×10^{-5}$ | 0.90 | 0.02 |
| 4499 | RPL18 | 0.51 | $1.7×10^{-5}$ | 0.32 | 0.005 |
| 4500 | TNPO3 | -0.38 | $1.7×10^{-5}$ | -0.57 | $2.6×10^{-5}$ |
| 4501 | TNFRSF4 | 2.82 | $1.7×10^{-5}$ | 3.44 | $4.5×10^{-4}$ |
| 4502 | NDUFAF8 | 0.89 | $1.8×10^{-5}$ | 0.44 | 0.007 |
| 4503 | TMEM164 | -0.72 | $1.8×10^{-5}$ | -0.62 | $8.1×10^{-5}$ |
| 4504 | KRT8P42 | 1.98 | $1.8×10^{-5}$ | 2.21 | 0.016 |
| 4505 | DMWD | 0.30 | $1.8×10^{-5}$ | 0.35 | 0.003 |
| 4506 | SMARCA2 | -0.98 | $1.8×10^{-5}$ | -1.20 | $3.0×10^{-4}$ |
| 4507 | CLTC | -0.67 | $1.8×10^{-5}$ | -0.96 | $6.8×10^{-6}$ |
| 4508 | TAB3 | -0.64 | $1.8×10^{-5}$ | -0.36 | 0.019 |
| 4509 | GCDH | 0.51 | $1.8×10^{-5}$ | 0.23 | 0.079 |
| 4510 | PSEN1 | -0.93 | $1.8×10^{-5}$ | -0.53 | $1.4×10^{-4}$ |
| 4511 | B3GALT5-AS1 | 1.81 | $1.8×10^{-5}$ | 2.13 | 0.002 |
| 4512 | ENSG00000278727.1 | 1.17 | $1.8×10^{-5}$ | 0.47 | 0.052 |
| 4513 | POLG2 | 0.50 | $1.8×10^{-5}$ | 0.50 | $4.0×10^{-4}$ |
| 4514 | CEP104 | 0.34 | $1.8×10^{-5}$ | 0.22 | 0.084 |
| 4515 | PAK6 | 2.26 | $1.8×10^{-5}$ | 3.54 | $3.8×10^{-5}$ |
| 4516 | PTPN2 | -0.80 | $1.8×10^{-5}$ | -0.41 | 0.001 |
| 4517 | PRSS53 | 1.12 | $1.8×10^{-5}$ | 1.22 | $2.1×10^{-5}$ |
| 4518 | MSH4 | 2.29 | $1.8×10^{-5}$ | 2.42 | 0.011 |
| 4519 | MICU1 | -0.39 | $1.8×10^{-5}$ | -0.42 | $3.0×10^{-4}$ |
| 4520 | ADAM28 | -1.64 | $1.8×10^{-5}$ | -1.07 | 0.134 |
| 4521 | FTO | -0.76 | $1.8×10^{-5}$ | -1.01 | $1.5×10^{-5}$ |
| 4522 | ENSG00000259891.1 | 1.00 | $1.8×10^{-5}$ | 1.04 | $4.8×10^{-4}$ |
| 4523 | OXA1L | 0.33 | $1.8×10^{-5}$ | 0.20 | 0.003 |
| 4524 | CXADR | 2.07 | $1.8×10^{-5}$ | 1.75 | 0.002 |
| 4525 | HSD11B2 | 2.24 | $1.8×10^{-5}$ | 2.09 | 0.014 |
| 4526 | ENSG00000270956.1 | 1.35 | $1.8×10^{-5}$ | 1.58 | $1.4×10^{-4}$ |
| 4527 | BCL2L2 | -0.43 | $1.8×10^{-5}$ | -0.20 | 0.097 |
| 4528 | EMSY-DT | 1.09 | $1.8×10^{-5}$ | 0.73 | 0.001 |
| 4529 | ENSG00000253455.1 | 2.35 | $1.8×10^{-5}$ | 1.61 | 0.036 |
| 4530 | ZNF165 | 1.33 | $1.8×10^{-5}$ | 1.64 | 0.002 |
| 4531 | DPY19L2P2 | 0.89 | $1.8×10^{-5}$ | 0.82 | $2.9×10^{-5}$ |
| 4532 | CROCC2 | 1.78 | $1.8×10^{-5}$ | 2.78 | $2.2×10^{-4}$ |
| 4533 | SCAPER | -0.91 | $1.9×10^{-5}$ | -1.06 | $2.9×10^{-4}$ |
| 4534 | TWNK | 1.44 | $1.9×10^{-5}$ | 2.03 | $7.6×10^{-6}$ |
| 4535 | SPAG5-AS1 | 2.14 | $1.9×10^{-5}$ | 1.76 | 0.006 |
| 4536 | EPG5 | -1.00 | $1.9×10^{-5}$ | -1.11 | $3.1×10^{-5}$ |
| 4537 | ATP6AP2 | 0.32 | $1.9×10^{-5}$ | 0.24 | 0.001 |
| 4538 | SNRNP25 | 0.68 | $1.9×10^{-5}$ | 0.33 | 0.013 |
| 4539 | DPH6 | -0.83 | $1.9×10^{-5}$ | -1.02 | $1.4×10^{-5}$ |
| 4540 | ENSG00000267160.1 | 1.40 | $1.9×10^{-5}$ | 1.26 | 0.002 |
| 4541 | BSG | 0.39 | $1.9×10^{-5}$ | 0.44 | $7.7×10^{-5}$ |
| 4542 | ENSG00000286832.1 | 2.47 | $1.9×10^{-5}$ | 3.07 | $6.0×10^{-4}$ |
| 4543 | ENSG00000287750.2 | 2.35 | $1.9×10^{-5}$ | 2.24 | 0.013 |
| 4544 | TANC2 | -0.91 | $1.9×10^{-5}$ | -1.02 | $2.2×10^{-5}$ |
| 4545 | SIX5 | -0.87 | $1.9×10^{-5}$ | -0.78 | $3.7×10^{-5}$ |
| 4546 | TAFAZZIN | -0.57 | $1.9×10^{-5}$ | -0.68 | $1.2×10^{-5}$ |
| 4547 | PSMA5 | -0.82 | $1.9×10^{-5}$ | -0.44 | $2.9×10^{-5}$ |

| Rank | Gene identifier | Versus all log2FC | Versus all q value | Versus healthy log2FC | Versus healthy q value |
|---|---|---|---|---|---|
| 4548 | ADAT3 | -1.06 | $1.9×10^{-5}$ | -0.88 | 0.001 |
| 4549 | ENSG00000266980.1 | 2.34 | $1.9×10^{-5}$ | 2.42 | 0.002 |
| 4550 | TARBP2 | 0.58 | $1.9×10^{-5}$ | 0.25 | 0.019 |
| 4551 | ENSG00000215146.5 | -1.23 | $1.9×10^{-5}$ | -0.99 | 0.027 |
| 4552 | USP34 | -0.70 | $1.9×10^{-5}$ | -1.02 | $6.0×10^{-5}$ |
| 4553 | SPPL2B | 0.41 | $1.9×10^{-5}$ | 0.36 | $9.7×10^{-4}$ |
| 4554 | ELOVL4 | 0.51 | $1.9×10^{-5}$ | 0.77 | $4.7×10^{-7}$ |
| 4555 | METTL4 | -0.74 | $1.9×10^{-5}$ | -0.47 | 0.006 |
| 4556 | TANC1 | -0.59 | $1.9×10^{-5}$ | -0.91 | $6.7×10^{-6}$ |
| 4557 | SFMBT2 | -1.18 | $1.9×10^{-5}$ | -0.90 | 0.01 |
| 4558 | RPL30 | 0.32 | $1.9×10^{-5}$ | 0.34 | 0.003 |
| 4559 | GTF2H1 | -0.73 | $2.0×10^{-5}$ | -0.66 | $1.7×10^{-6}$ |
| 4560 | FNTA | -0.39 | $2.0×10^{-5}$ | -0.21 | 0.046 |
| 4561 | ENSG00000283148.1 | 2.19 | $2.0×10^{-5}$ | 2.17 | 0.012 |
| 4562 | KTN1 | -0.47 | $2.0×10^{-5}$ | -0.42 | $2.1×10^{-4}$ |
| 4563 | TRIM44 | -0.48 | $2.0×10^{-5}$ | -0.29 | 0.007 |
| 4564 | MCMBP | -0.53 | $2.0×10^{-5}$ | -0.55 | $2.8×10^{-5}$ |
| 4565 | ZNF778 | 0.83 | $2.0×10^{-5}$ | 1.07 | $6.3×10^{-6}$ |
| 4566 | NHP2 | 0.43 | $2.0×10^{-5}$ | 0.27 | 0.038 |
| 4567 | RPL13AP20 | 1.13 | $2.0×10^{-5}$ | 0.82 | 0.075 |
| 4568 | DIRC1 | 1.74 | $2.0×10^{-5}$ | 2.10 | $3.9×10^{-5}$ |
| 4569 | TTC1 | -0.51 | $2.0×10^{-5}$ | -0.45 | $3.2×10^{-5}$ |
| 4570 | AARD | 2.22 | $2.0×10^{-5}$ | 3.13 | $9.1×10^{-5}$ |
| 4571 | TIMM10B | 0.45 | $2.0×10^{-5}$ | 0.32 | $6.5×10^{-4}$ |
| 4572 | TRA2A | -0.75 | $2.0×10^{-5}$ | -0.63 | $1.8×10^{-4}$ |
| 4573 | BCLAF3 | -0.59 | $2.0×10^{-5}$ | -0.80 | $2.4×10^{-4}$ |
| 4574 | SORCS2 | 1.20 | $2.0×10^{-5}$ | 0.97 | 0.002 |
| 4575 | CHD8 | -0.85 | $2.0×10^{-5}$ | -0.60 | $1.4×10^{-4}$ |
| 4576 | FAM89B | 0.52 | $2.0×10^{-5}$ | 0.23 | 0.006 |
| 4577 | FYTTD1 | -0.93 | $2.0×10^{-5}$ | -0.53 | $9.0×10^{-4}$ |
| 4578 | ENSG00000271590.1 | -1.43 | $2.0×10^{-5}$ | -1.45 | 0.007 |
| 4579 | TMEM17 | 1.35 | $2.0×10^{-5}$ | 0.38 | 0.035 |
| 4580 | ENSG00000286268.1 | 2.49 | $2.0×10^{-5}$ | 2.65 | $4.9×10^{-4}$ |
| 4581 | HOXA7 | 1.04 | $2.0×10^{-5}$ | 0.60 | $3.9×10^{-4}$ |
| 4582 | ADI1 | 0.64 | $2.0×10^{-5}$ | 0.26 | 0.007 |
| 4583 | ARHGAP42 | -0.93 | $2.0×10^{-5}$ | -0.82 | 0.002 |
| 4584 | LINC02550 | 1.83 | $2.0×10^{-5}$ | 2.33 | $7.1×10^{-4}$ |
| 4585 | CLPB | 0.43 | $2.0×10^{-5}$ | 0.26 | 0.01 |
| 4586 | ADAM12 | -0.75 | $2.0×10^{-5}$ | -0.57 | $3.8×10^{-5}$ |
| 4587 | MUSTN1 | 2.76 | $2.0×10^{-5}$ | 3.92 | $1.2×10^{-5}$ |
| 4588 | CFAP298-TCP10L | 0.67 | $2.0×10^{-5}$ | 0.87 | $1.6×10^{-4}$ |
| 4589 | GLO1 | 0.43 | $2.0×10^{-5}$ | 0.18 | 0.005 |
| 4590 | PRKACB-DT | 1.37 | $2.1×10^{-5}$ | 1.16 | 0.002 |
| 4591 | MFSD14C | -0.67 | $2.1×10^{-5}$ | -0.51 | $7.0×10^{-4}$ |
| 4592 | DANT2 | 1.93 | $2.1×10^{-5}$ | 2.55 | $2.7×10^{-4}$ |
| 4593 | HAUS1 | -1.03 | $2.1×10^{-5}$ | -1.26 | $2.0×10^{-6}$ |
| 4594 | ZNF226 | -0.50 | $2.1×10^{-5}$ | -0.28 | 0.039 |
| 4595 | TTC34 | 1.69 | $2.1×10^{-5}$ | 2.53 | $8.6×10^{-4}$ |
| 4596 | ZNF75D | -0.87 | $2.1×10^{-5}$ | -0.87 | $5.2×10^{-5}$ |
| 4597 | WDR36 | -0.65 | $2.1×10^{-5}$ | -0.40 | 0.001 |

| Rank | Gene identifier | Versus all log2FC | Versus all q value | Versus healthy log2FC | Versus healthy q value |
| --- | --- | --- | --- | --- | --- |
| 4598 | PLEKHO2 | -0.55 | $2.1×10^{-5}$ | -0.67 | $6.2×10^{-7}$ |
| 4599 | ANAPC10 | -0.50 | $2.1×10^{-5}$ | -0.37 | 0.038 |
| 4600 | FRMPD4 | -1.86 | $2.1×10^{-5}$ | -1.27 | 0.007 |
| 4601 | MEA1 | 0.36 | $2.1×10^{-5}$ | 0.37 | $5.2×10^{-4}$ |
| 4602 | FILNC1 | 2.19 | $2.1×10^{-5}$ | 4.12 | $2.5×10^{-6}$ |
| 4603 | RPL32 | 0.35 | $2.1×10^{-5}$ | 0.39 | $9.0×10^{-4}$ |
| 4604 | PTMS | 0.61 | $2.1×10^{-5}$ | 0.51 | $2.9×10^{-5}$ |
| 4605 | ETFA | -0.39 | $2.1×10^{-5}$ | -0.62 | $2.6×10^{-6}$ |
| 4606 | KAT6B | -0.94 | $2.1×10^{-5}$ | -1.33 | $4.3×10^{-6}$ |
| 4607 | SCYL2 | -0.48 | $2.1×10^{-5}$ | -0.36 | $4.0×10^{-4}$ |
| 4608 | NANS | 0.69 | $2.1×10^{-5}$ | 0.93 | $8.4×10^{-6}$ |
| 4609 | MANBAL | 0.34 | $2.1×10^{-5}$ | 0.37 | $5.0×10^{-4}$ |
| 4610 | EIF4G3 | -0.47 | $2.1×10^{-5}$ | -0.57 | $3.1×10^{-4}$ |
| 4611 | OSMR | -0.94 | $2.1×10^{-5}$ | -0.39 | 0.009 |
| 4612 | ANAPC15 | 0.59 | $2.1×10^{-5}$ | 0.42 | 0.001 |
| 4613 | TRAF6 | -0.58 | $2.1×10^{-5}$ | -0.36 | 0.033 |
| 4614 | MARCKSL1 | 1.87 | $2.1×10^{-5}$ | 2.87 | $1.5×10^{-6}$ |
| 4615 | VAMP3 | 0.48 | $2.1×10^{-5}$ | 0.37 | $1.7×10^{-4}$ |
| 4616 | NCLN | 0.46 | $2.1×10^{-5}$ | 0.43 | 0.015 |
| 4617 | FZD1 | 0.83 | $2.2×10^{-5}$ | 0.92 | $2.4×10^{-7}$ |
| 4618 | FAM83A-AS1 | 2.11 | $2.2×10^{-5}$ | 2.26 | 0.018 |
| 4619 | RPS29 | 0.48 | $2.2×10^{-5}$ | 0.68 | $5.3×10^{-5}$ |
| 4620 | ENSG00000245281.8 | 1.52 | $2.2×10^{-5}$ | 1.21 | 0.001 |
| 4621 | LRRC42 | -0.38 | $2.2×10^{-5}$ | -0.44 | $3.0×10^{-5}$ |
| 4622 | TYMS | 1.10 | $2.2×10^{-5}$ | 0.38 | 0.014 |
| 4623 | SCGB1B2P | -1.82 | $2.2×10^{-5}$ | -1.92 | 0.004 |
| 4624 | ENSG00000273320.1 | 2.06 | $2.2×10^{-5}$ | 2.46 | $7.7×10^{-4}$ |
| 4625 | ENSG00000169084.15 | -1.00 | $2.2×10^{-5}$ | -0.71 | $1.4×10^{-6}$ |
| 4626 | ENSG00000289275.1 | 1.81 | $2.2×10^{-5}$ | 1.76 | 0.005 |
| 4627 | GSTT2B | 1.35 | $2.2×10^{-5}$ | 0.95 | $3.8×10^{-6}$ |
| 4628 | C1D | 0.45 | $2.2×10^{-5}$ | 0.57 | $1.1×10^{-4}$ |
| 4629 | POMGNT2 | 1.05 | $2.2×10^{-5}$ | 0.76 | $2.6×10^{-5}$ |
| 4630 | DCAF10 | -0.60 | $2.2×10^{-5}$ | -0.45 | $6.2×10^{-5}$ |
| 4631 | ENSG00000256056.1 | 2.89 | $2.2×10^{-5}$ | 3.74 | $8.6×10^{-6}$ |
| 4632 | PRKACB | -0.63 | $2.2×10^{-5}$ | -0.93 | $1.7×10^{-5}$ |
| 4633 | LINC02575 | 1.33 | $2.2×10^{-5}$ | 1.83 | 0.005 |
| 4634 | DNAJC16 | -0.46 | $2.2×10^{-5}$ | -0.33 | 0.012 |
| 4635 | MYL12-AS1 | 2.18 | $2.2×10^{-5}$ | 2.33 | 0.005 |
| 4636 | ZCCHC17 | -0.32 | $2.2×10^{-5}$ | -0.40 | $1.9×10^{-4}$ |
| 4637 | RAPGEF6 | -1.20 | $2.2×10^{-5}$ | -1.84 | $3.1×10^{-6}$ |
| 4638 | TAFA3 | 2.25 | $2.2×10^{-5}$ | 3.23 | $6.5×10^{-5}$ |
| 4639 | ENSG00000260669.2 | 0.85 | $2.2×10^{-5}$ | 1.00 | 0.004 |
| 4640 | ARHGAP39 | -0.57 | $2.2×10^{-5}$ | -0.35 | 0.046 |
| 4641 | LINC01588 | 1.27 | $2.3×10^{-5}$ | 1.92 | $2.4×10^{-5}$ |
| 4642 | ENSG00000274929.1 | 2.17 | $2.3×10^{-5}$ | 2.77 | $2.1×10^{-4}$ |
| 4643 | ENSG00000289065.1 | 1.43 | $2.3×10^{-5}$ | 1.91 | $1.3×10^{-4}$ |
| 4644 | ENSG00000289412.1 | 1.15 | $2.3×10^{-5}$ | 1.19 | $6.6×10^{-4}$ |
| 4645 | TMEM14A | 0.85 | $2.3×10^{-5}$ | 0.34 | $3.2×10^{-4}$ |
| 4646 | VEGFC | -1.38 | $2.3×10^{-5}$ | -0.80 | $7.5×10^{-7}$ |
| 4647 | MYO15B | 1.56 | $2.3×10^{-5}$ | 1.22 | $6.4×10^{-5}$ |

| Rank | Gene identifier | Versus all log2FC | Versus all q value | Versus healthy log2FC | Versus healthy q value |
|---|---|---|---|---|---|
| 4648 | KIF13B | -0.67 | $2.3×10^{-5}$ | -0.68 | $2.0×10^{-4}$ |
| 4649 | EMC4 | 0.38 | $2.3×10^{-5}$ | 0.42 | $1.7×10^{-4}$ |
| 4650 | KIAA0753 | -0.47 | $2.3×10^{-5}$ | -0.25 | 0.054 |
| 4651 | PCOTH | 0.88 | $2.3×10^{-5}$ | 0.47 | 0.094 |
| 4652 | BCL2L1 | -0.38 | $2.3×10^{-5}$ | -0.47 | $4.2×10^{-6}$ |
| 4653 | CYB5R4 | -0.60 | $2.3×10^{-5}$ | -0.48 | 0.002 |
| 4654 | GOLGA5 | -0.29 | $2.3×10^{-5}$ | -0.38 | $1.3×10^{-4}$ |
| 4655 | SPTBN1 | -0.43 | $2.3×10^{-5}$ | -0.63 | $3.1×10^{-5}$ |
| 4656 | EPB41L4A | -1.73 | $2.3×10^{-5}$ | -1.50 | $1.4×10^{-4}$ |
| 4657 | PYROXD1 | -0.77 | $2.4×10^{-5}$ | -0.61 | $3.2×10^{-6}$ |
| 4658 | FAM214B | 0.48 | $2.4×10^{-5}$ | 0.35 | $4.3×10^{-4}$ |
| 4659 | TPRG1-AS1 | 2.32 | $2.4×10^{-5}$ | 2.76 | $3.6×10^{-4}$ |
| 4660 | DERA | -0.66 | $2.4×10^{-5}$ | -0.97 | $5.8×10^{-6}$ |
| 4661 | TRIM41 | 0.32 | $2.4×10^{-5}$ | 0.47 | $7.4×10^{-6}$ |
| 4662 | SFT2D2 | -0.63 | $2.4×10^{-5}$ | -0.66 | $2.9×10^{-5}$ |
| 4663 | CLCA1 | 2.29 | $2.4×10^{-5}$ | 1.77 | 0.034 |
| 4664 | SNAPC4 | -0.53 | $2.4×10^{-5}$ | -0.30 | 0.006 |
| 4665 | HADHB | -0.30 | $2.4×10^{-5}$ | -0.30 | $2.3×10^{-4}$ |
| 4666 | BCORL1 | -0.72 | $2.4×10^{-5}$ | -0.70 | $7.7×10^{-5}$ |
| 4667 | NMT1 | -0.42 | $2.4×10^{-5}$ | -0.23 | 0.003 |
| 4668 | INHCAP | 2.05 | $2.4×10^{-5}$ | 2.26 | 0.003 |
| 4669 | TRPV4 | 1.02 | $2.4×10^{-5}$ | 1.03 | $4.2×10^{-6}$ |
| 4670 | TDP1 | -0.84 | $2.4×10^{-5}$ | -1.24 | $1.8×10^{-5}$ |
| 4671 | SRRD | 0.54 | $2.4×10^{-5}$ | 0.32 | 0.009 |
| 4672 | ESAM | 2.09 | $2.4×10^{-5}$ | 2.47 | $5.1×10^{-4}$ |
| 4673 | ENSG00000261513.1 | 1.47 | $2.5×10^{-5}$ | 1.03 | 0.028 |
| 4674 | POGZ | -0.43 | $2.5×10^{-5}$ | -0.29 | 0.022 |
| 4675 | ENSG00000273275.1 | 1.86 | $2.5×10^{-5}$ | 2.82 | $2.7×10^{-4}$ |
| 4676 | ZBTB8OS | -0.35 | $2.5×10^{-5}$ | -0.30 | 0.006 |
| 4677 | LGR4 | -0.64 | $2.5×10^{-5}$ | -0.63 | 0.002 |
| 4678 | ELDR | 2.51 | $2.5×10^{-5}$ | 2.91 | $7.0×10^{-4}$ |
| 4679 | MSH3 | -0.80 | $2.5×10^{-5}$ | -1.19 | $1.6×10^{-5}$ |
| 4680 | CHD1 | -1.36 | $2.5×10^{-5}$ | -0.80 | $2.4×10^{-4}$ |
| 4681 | EPHX2 | 1.20 | $2.5×10^{-5}$ | 0.82 | $1.6×10^{-4}$ |
| 4682 | CDC14A | -1.23 | $2.5×10^{-5}$ | -0.59 | 0.005 |
| 4683 | MPV17 | 0.41 | $2.5×10^{-5}$ | 0.34 | $1.4×10^{-4}$ |
| 4684 | RASSF6 | 2.45 | $2.5×10^{-5}$ | 2.56 | 0.007 |
| 4685 | USP42 | -1.16 | $2.5×10^{-5}$ | -0.67 | $2.0×10^{-4}$ |
| 4686 | DEGS1 | 0.54 | $2.5×10^{-5}$ | 0.44 | $4.8×10^{-6}$ |
| 4687 | IKBKG | -0.29 | $2.5×10^{-5}$ | -0.21 | 0.006 |
| 4688 | ZBTB8A | -0.65 | $2.5×10^{-5}$ | -0.81 | $6.8×10^{-5}$ |
| 4689 | SDC2 | 0.66 | $2.5×10^{-5}$ | 0.34 | 0.011 |
| 4690 | ENSG00000250041.3 | 1.09 | $2.5×10^{-5}$ | 0.81 | $9.9×10^{-6}$ |
| 4691 | TMCC3 | 1.11 | $2.5×10^{-5}$ | 1.19 | 0.002 |
| 4692 | ZBED6 | -0.74 | $2.5×10^{-5}$ | -0.85 | 0.002 |
| 4693 | LINC01823 | 2.42 | $2.5×10^{-5}$ | 2.37 | 0.016 |
| 4694 | C15ORF61 | 0.72 | $2.5×10^{-5}$ | 0.29 | 0.04 |
| 4695 | AGGF1 | -0.58 | $2.6×10^{-5}$ | -0.77 | $7.2×10^{-5}$ |
| 4696 | CENPE | -0.89 | $2.6×10^{-5}$ | -1.33 | $4.2×10^{-6}$ |
| 4697 | ENSG00000260920.2 | 1.11 | $2.6×10^{-5}$ | 0.39 | 0.024 |

| Rank | Gene identifier | Versus all log2FC | Versus all q value | Versus healthy log2FC | Versus healthy q value |
| --- | --- | --- | --- | --- | --- |
| 4698 | ENSG00000276505.1 | 2.23 | $2.6×10^{-5}$ | 2.74 | $2.7×10^{-4}$ |
| 4699 | AFF1 | -0.94 | $2.6×10^{-5}$ | -0.49 | 0.001 |
| 4700 | ARHGAP5-AS1 | 0.88 | $2.6×10^{-5}$ | 0.86 | 0.015 |
| 4701 | GPR20 | 2.29 | $2.6×10^{-5}$ | 2.26 | 0.002 |
| 4702 | ANKDD1A | -0.92 | $2.6×10^{-5}$ | -0.66 | 0.002 |
| 4703 | TRIM13 | 0.35 | $2.6×10^{-5}$ | 0.31 | $3.1×10^{-4}$ |
| 4704 | LINC00570 | 2.20 | $2.6×10^{-5}$ | 2.72 | $6.2×10^{-5}$ |
| 4705 | NFKB1 | -1.40 | $2.6×10^{-5}$ | -0.96 | $1.7×10^{-6}$ |
| 4706 | PPM1A | -0.35 | $2.6×10^{-5}$ | -0.44 | $7.6×10^{-5}$ |
| 4707 | HHIP | 1.16 | $2.6×10^{-5}$ | 1.76 | $7.7×10^{-4}$ |
| 4708 | ENSG00000254539.1 | -1.83 | $2.6×10^{-5}$ | -1.12 | 0.061 |
| 4709 | LINC02767 | 2.18 | $2.6×10^{-5}$ | 3.77 | $1.7×10^{-5}$ |
| 4710 | SRGAP2 | -0.89 | $2.6×10^{-5}$ | -0.66 | $1.1×10^{-6}$ |
| 4711 | GREM1 | -1.48 | $2.6×10^{-5}$ | -0.85 | $1.1×10^{-5}$ |
| 4712 | HOXB4 | -0.81 | $2.7×10^{-5}$ | -0.49 | 0.001 |
| 4713 | TNPO2 | 0.29 | $2.7×10^{-5}$ | 0.33 | $2.7×10^{-4}$ |
| 4714 | UAP1 | -0.64 | $2.7×10^{-5}$ | -0.59 | $8.1×10^{-5}$ |
| 4715 | ZNF684 | 0.94 | $2.7×10^{-5}$ | 0.71 | 0.007 |
| 4716 | LIF-AS2 | 2.76 | $2.7×10^{-5}$ | 4.71 | $7.4×10^{-8}$ |
| 4717 | SURF1 | 0.44 | $2.7×10^{-5}$ | 0.30 | 0.005 |
| 4718 | FASTKD1 | -0.53 | $2.7×10^{-5}$ | -0.67 | $8.9×10^{-5}$ |
| 4719 | GPN3 | 0.84 | $2.7×10^{-5}$ | 0.65 | $5.0×10^{-5}$ |
| 4720 | ZNF696 | 0.65 | $2.7×10^{-5}$ | 0.48 | $9.7×10^{-4}$ |
| 4721 | DGCR11 | 0.53 | $2.7×10^{-5}$ | 0.41 | 0.04 |
| 4722 | NLK | -0.69 | $2.7×10^{-5}$ | -0.28 | 0.136 |
| 4723 | ADGRF4 | 2.29 | $2.7×10^{-5}$ | 2.52 | 0.009 |
| 4724 | SUGT1 | -0.29 | $2.7×10^{-5}$ | -0.35 | $1.4×10^{-4}$ |
| 4725 | MT-ND4L | 0.85 | $2.7×10^{-5}$ | 1.02 | $1.0×10^{-6}$ |
| 4726 | ENSG00000243302.3 | -1.31 | $2.7×10^{-5}$ | -0.52 | 0.042 |
| 4727 | MXRA5 | -1.23 | $2.7×10^{-5}$ | -1.92 | $3.6×10^{-7}$ |
| 4728 | NPIPB5 | -0.93 | $2.7×10^{-5}$ | -0.32 | 0.044 |
| 4729 | DHRS4 | 0.56 | $2.8×10^{-5}$ | 0.27 | 0.025 |
| 4730 | MAP3K11 | -0.70 | $2.8×10^{-5}$ | -0.38 | $2.5×10^{-4}$ |
| 4731 | YWHAB | -0.28 | $2.8×10^{-5}$ | -0.38 | $2.9×10^{-6}$ |
| 4732 | TRIM37 | -0.56 | $2.8×10^{-5}$ | -0.68 | $3.4×10^{-4}$ |
| 4733 | NDUFB4 | 0.47 | $2.8×10^{-5}$ | 0.54 | $8.1×10^{-6}$ |
| 4734 | FBXL15 | 0.62 | $2.8×10^{-5}$ | 0.36 | 0.007 |
| 4735 | TPK1 | -0.94 | $2.8×10^{-5}$ | -1.13 | $4.2×10^{-4}$ |
| 4736 | ZNF630 | 0.90 | $2.8×10^{-5}$ | 0.58 | 0.014 |
| 4737 | PTBP2 | -0.84 | $2.8×10^{-5}$ | -0.74 | $4.4×10^{-4}$ |
| 4738 | POM121C | -0.34 | $2.8×10^{-5}$ | -0.31 | 0.006 |
| 4739 | ENSG00000282034.1 | -0.80 | $2.8×10^{-5}$ | -0.37 | 0.008 |
| 4740 | TPRG1L | 0.64 | $2.8×10^{-5}$ | 0.35 | 0.003 |
| 4741 | AUH | -0.79 | $2.8×10^{-5}$ | -0.87 | $1.8×10^{-4}$ |
| 4742 | SBNO1-AS1 | 1.13 | $2.8×10^{-5}$ | 1.11 | $4.8×10^{-5}$ |
| 4743 | ENSG00000257258.2 | 2.01 | $2.8×10^{-5}$ | 2.00 | 0.036 |
| 4744 | ENSG00000253632.1 | 1.95 | $2.8×10^{-5}$ | 1.70 | 0.025 |
| 4745 | ANKMY2 | -0.88 | $2.8×10^{-5}$ | -0.76 | $2.5×10^{-5}$ |
| 4746 | SAXO2 | 1.08 | $2.8×10^{-5}$ | 1.44 | $8.4×10^{-4}$ |
| 4747 | ENSG00000261094.2 | 1.06 | $2.8×10^{-5}$ | 1.32 | 0.006 |

| Rank | Gene identifier | Versus all log2FC | Versus all q value | Versus healthy log2FC | Versus healthy q value |
| --- | --- | --- | --- | --- | --- |
| 4748 | FRMD6 | -0.75 | $2.9×10^{-5}$ | -0.79 | $1.1×10^{-6}$ |
| 4749 | H2BC13 | 2.02 | $2.9×10^{-5}$ | 2.00 | 0.022 |
| 4750 | DLG1 | -0.76 | $2.9×10^{-5}$ | -1.11 | $2.1×10^{-5}$ |
| 4751 | CYFIP2 | 0.82 | $2.9×10^{-5}$ | 0.66 | $8.3×10^{-4}$ |
| 4752 | LBHD2 | 2.12 | $2.9×10^{-5}$ | 2.52 | 0.008 |
| 4753 | CCDC71 | -0.37 | $3.0×10^{-5}$ | -0.43 | $2.3×10^{-4}$ |
| 4754 | ZNF28 | 0.66 | $3.0×10^{-5}$ | 0.81 | $1.3×10^{-5}$ |
| 4755 | KLK4 | 2.30 | $3.0×10^{-5}$ | 2.89 | $4.1×10^{-4}$ |
| 4756 | ENSG00000288869.1 | 2.29 | $3.0×10^{-5}$ | 3.25 | $3.5×10^{-4}$ |
| 4757 | NCOA1 | -0.99 | $3.0×10^{-5}$ | -0.98 | $1.0×10^{-4}$ |
| 4758 | DUOX2 | 1.70 | $3.0×10^{-5}$ | 2.60 | 0.001 |
| 4759 | MTATP6P1 | 0.90 | $3.0×10^{-5}$ | 0.76 | $1.2×10^{-5}$ |
| 4760 | C9ORF43 | 1.58 | $3.0×10^{-5}$ | 0.77 | 0.025 |
| 4761 | ENSG00000284652.1 | 2.22 | $3.0×10^{-5}$ | 1.97 | 0.008 |
| 4762 | ENSG00000286786.1 | 1.79 | $3.0×10^{-5}$ | 1.23 | 0.04 |
| 4763 | BAZ2A | -1.03 | $3.0×10^{-5}$ | -0.53 | $5.3×10^{-4}$ |
| 4764 | UBE2J1 | -0.44 | $3.0×10^{-5}$ | -0.35 | $3.5×10^{-4}$ |
| 4765 | TCEAL7 | 1.17 | $3.0×10^{-5}$ | 1.10 | $3.2×10^{-6}$ |
| 4766 | RPSAP24 | 2.07 | $3.0×10^{-5}$ | 2.71 | $7.0×10^{-4}$ |
| 4767 | SPECC1-DT | 2.31 | $3.0×10^{-5}$ | 1.59 | 0.05 |
| 4768 | ZNF276 | -0.50 | $3.0×10^{-5}$ | -0.20 | 0.067 |
| 4769 | PDLIM4 | 0.96 | $3.0×10^{-5}$ | 1.31 | $3.3×10^{-5}$ |
| 4770 | C9ORF116 | 1.27 | $3.0×10^{-5}$ | 0.49 | 0.005 |
| 4771 | TRAF3IP2-AS1 | -0.86 | $3.0×10^{-5}$ | -0.49 | 0.009 |
| 4772 | KCNJ14 | 1.59 | $3.0×10^{-5}$ | 1.83 | 0.002 |
| 4773 | CACNA2D4 | 1.23 | $3.0×10^{-5}$ | 1.61 | $1.3×10^{-4}$ |
| 4774 | RPL26L1 | 0.63 | $3.1×10^{-5}$ | 0.54 | 0.001 |
| 4775 | ENSG00000272810.1 | 2.27 | $3.1×10^{-5}$ | 2.25 | 0.002 |
| 4776 | KRT34 | 1.74 | $3.1×10^{-5}$ | 2.61 | $6.4×10^{-5}$ |
| 4777 | FARS2 | -0.53 | $3.1×10^{-5}$ | -0.76 | $3.3×10^{-5}$ |
| 4778 | AFDN | -0.87 | $3.1×10^{-5}$ | -0.44 | $2.7×10^{-4}$ |
| 4779 | FLAD1 | 0.61 | $3.1×10^{-5}$ | 0.84 | $7.2×10^{-5}$ |
| 4780 | PIGM | 0.66 | $3.1×10^{-5}$ | 0.26 | 0.034 |
| 4781 | SMAD1 | -0.86 | $3.1×10^{-5}$ | -0.71 | $1.3×10^{-4}$ |
| 4782 | USE1 | 0.65 | $3.1×10^{-5}$ | 0.29 | 0.011 |
| 4783 | FAM104B | 0.70 | $3.1×10^{-5}$ | 0.33 | 0.018 |
| 4784 | AGAP3 | -0.37 | $3.1×10^{-5}$ | -0.47 | $2.2×10^{-6}$ |
| 4785 | MBD6 | 0.51 | $3.1×10^{-5}$ | 0.54 | $3.5×10^{-5}$ |
| 4786 | RRBP1 | -0.84 | $3.1×10^{-5}$ | -0.79 | $2.4×10^{-6}$ |
| 4787 | DERL1 | 0.41 | $3.1×10^{-5}$ | 0.58 | $3.5×10^{-6}$ |
| 4788 | PRKX | -0.64 | $3.2×10^{-5}$ | -0.74 | $1.3×10^{-5}$ |
| 4789 | ZBED9 | 2.35 | $3.2×10^{-5}$ | 3.19 | $7.4×10^{-4}$ |
| 4790 | SLC9A3-AS1 | 0.80 | $3.2×10^{-5}$ | 0.63 | $2.5×10^{-6}$ |
| 4791 | GPATCH2 | -0.89 | $3.2×10^{-5}$ | -0.49 | 0.002 |
| 4792 | LINC00910 | 0.57 | $3.2×10^{-5}$ | 0.59 | $6.5×10^{-5}$ |
| 4793 | EPS15 | -0.85 | $3.2×10^{-5}$ | -0.88 | $1.3×10^{-5}$ |
| 4794 | ENSG00000285856.1 | 2.34 | $3.2×10^{-5}$ | 2.77 | 0.003 |
| 4795 | TMEM260 | -0.33 | $3.2×10^{-5}$ | -0.35 | $3.4×10^{-4}$ |
| 4796 | PKP3 | 1.10 | $3.2×10^{-5}$ | 0.83 | $7.1×10^{-4}$ |
| 4797 | CASP2 | -0.83 | $3.2×10^{-5}$ | -0.89 | $4.4×10^{-5}$ |

| Rank | Gene identifier | Versus all log2FC | Versus all q value | Versus healthy log2FC | Versus healthy q value |
|---|---|---|---|---|---|
| 4798 | NEURL4 | 0.33 | $3.2×10^{-5}$ | 0.34 | 0.001 |
| 4799 | ABCG4 | 2.14 | $3.2×10^{-5}$ | 1.46 | 0.003 |
| 4800 | HS3ST3A1 | -1.17 | $3.2×10^{-5}$ | -0.65 | $4.3×10^{-6}$ |
| 4801 | ENSG00000285108.1 | 2.19 | $3.3×10^{-5}$ | 2.89 | $4.7×10^{-4}$ |
| 4802 | LINC02470 | 1.96 | $3.3×10^{-5}$ | 2.49 | 0.002 |
| 4803 | SH3BP5L | 0.38 | $3.3×10^{-5}$ | 0.20 | 0.008 |
| 4804 | LINC01802 | 1.77 | $3.3×10^{-5}$ | 1.48 | 0.114 |
| 4805 | GFER | 0.39 | $3.3×10^{-5}$ | 0.44 | $5.7×10^{-4}$ |
| 4806 | WHAMM | -0.89 | $3.3×10^{-5}$ | -0.45 | $4.0×10^{-4}$ |
| 4807 | ENSG00000258811.1 | 2.52 | $3.3×10^{-5}$ | 3.60 | $1.0×10^{-5}$ |
| 4808 | TRAPPC10 | -0.53 | $3.3×10^{-5}$ | -0.31 | 0.002 |
| 4809 | ZNF862 | 0.62 | $3.3×10^{-5}$ | 0.49 | $1.9×10^{-5}$ |
| 4810 | SSC4D | 1.53 | $3.3×10^{-5}$ | 1.23 | 0.018 |
| 4811 | PABPC1P4 | 0.89 | $3.3×10^{-5}$ | 1.13 | $2.9×10^{-5}$ |
| 4812 | ENSG00000273056.1 | 2.21 | $3.3×10^{-5}$ | 2.52 | 0.005 |
| 4813 | PHLDA1-DT | 1.81 | $3.3×10^{-5}$ | 3.35 | $4.4×10^{-5}$ |
| 4814 | TAMM41 | -0.66 | $3.3×10^{-5}$ | -0.91 | $1.3×10^{-5}$ |
| 4815 | ZRANB2 | -0.44 | $3.4×10^{-5}$ | -0.23 | 0.016 |
| 4816 | CDS1 | 1.08 | $3.4×10^{-5}$ | 1.33 | $9.5×10^{-4}$ |
| 4817 | CPLANE2 | 0.73 | $3.4×10^{-5}$ | 0.35 | 0.035 |
| 4818 | DPP9 | -0.39 | $3.4×10^{-5}$ | -0.61 | $7.7×10^{-7}$ |
| 4819 | DKKL1 | 1.98 | $3.4×10^{-5}$ | 2.65 | 0.001 |
| 4820 | ENSG00000273189.1 | 1.89 | $3.4×10^{-5}$ | 3.24 | $1.0×10^{-5}$ |
| 4821 | LINC00482 | 2.10 | $3.4×10^{-5}$ | 2.36 | 0.001 |
| 4822 | ENSG00000264058.2 | 2.42 | $3.4×10^{-5}$ | 3.00 | 0.003 |
| 4823 | PTPRR | 1.45 | $3.4×10^{-5}$ | 1.35 | $5.6×10^{-4}$ |
| 4824 | GATD3B | 0.59 | $3.4×10^{-5}$ | 0.48 | 0.005 |
| 4825 | RCL1 | 0.85 | $3.4×10^{-5}$ | 0.90 | $9.5×10^{-6}$ |
| 4826 | MIR924HG | -1.55 | $3.4×10^{-5}$ | -1.79 | 0.002 |
| 4827 | YTHDC2 | -0.66 | $3.4×10^{-5}$ | -0.91 | $2.5×10^{-5}$ |
| 4828 | ENSG00000288961.1 | 1.04 | $3.4×10^{-5}$ | 1.09 | 0.003 |
| 4829 | RAB5A | -0.75 | $3.4×10^{-5}$ | -0.46 | $5.2×10^{-4}$ |
| 4830 | LNCTAM34A | 0.84 | $3.4×10^{-5}$ | 0.81 | 0.004 |
| 4831 | AAK1 | -0.73 | $3.4×10^{-5}$ | -0.49 | 0.002 |
| 4832 | GALNT6 | 0.41 | $3.5×10^{-5}$ | 0.26 | 0.024 |
| 4833 | SF3A2 | -0.36 | $3.5×10^{-5}$ | -0.48 | $7.2×10^{-6}$ |
| 4834 | HMGXB3 | 0.31 | $3.5×10^{-5}$ | 0.33 | $1.3×10^{-4}$ |
| 4835 | ENSG00000260947.1 | 2.31 | $3.5×10^{-5}$ | 2.57 | 0.003 |
| 4836 | POLD1 | -0.52 | $3.5×10^{-5}$ | -0.79 | $1.4×10^{-6}$ |
| 4837 | GPD1 | 1.98 | $3.5×10^{-5}$ | 2.02 | 0.002 |
| 4838 | NFYC | 0.45 | $3.5×10^{-5}$ | 0.62 | $3.2×10^{-6}$ |
| 4839 | ENSG00000265690.7 | 0.80 | $3.5×10^{-5}$ | 0.78 | 0.002 |
| 4840 | LINC01010 | 1.40 | $3.5×10^{-5}$ | 2.09 | $7.0×10^{-5}$ |
| 4841 | LINC02897 | 1.59 | $3.5×10^{-5}$ | 1.06 | 0.01 |
| 4842 | SQLE-DT | 1.83 | $3.5×10^{-5}$ | 2.23 | 0.001 |
| 4843 | ENSG00000261103.3 | 1.97 | $3.5×10^{-5}$ | 2.17 | $6.6×10^{-4}$ |
| 4844 | ZKSCAN7 | -0.73 | $3.5×10^{-5}$ | -0.60 | 0.03 |
| 4845 | SLC25A34 | 1.14 | $3.6×10^{-5}$ | 1.48 | 0.001 |
| 4846 | ENSG00000251148.1 | 1.79 | $3.6×10^{-5}$ | 1.93 | 0.014 |
| 4847 | PRAF2 | 0.69 | $3.6×10^{-5}$ | 0.45 | $3.6×10^{-4}$ |

| Rank | Gene identifier | Versus all log2FC | Versus all q value | Versus healthy log2FC | Versus healthy q value |
| --- | --- | --- | --- | --- | --- |
| 4848 | ENSG00000279809.1 | 3.83 | $3.6×10^{-5}$ | 3.93 | 0.031 |
| 4849 | MEIG1 | 1.55 | $3.6×10^{-5}$ | 1.66 | 0.002 |
| 4850 | ENSG00000243679.1 | -1.26 | $3.6×10^{-5}$ | -0.62 | 0.009 |
| 4851 | TCF25 | -0.51 | $3.6×10^{-5}$ | -0.72 | $2.3×10^{-7}$ |
| 4852 | KIF26B | -1.76 | $3.6×10^{-5}$ | -1.27 | 0.028 |
| 4853 | PCDH12 | 0.96 | $3.6×10^{-5}$ | 1.40 | 0.01 |
| 4854 | LPAR2 | 0.73 | $3.6×10^{-5}$ | 1.03 | $1.0×10^{-5}$ |
| 4855 | RPSAP31 | 2.41 | $3.6×10^{-5}$ | 1.23 | 0.133 |
| 4856 | ENSG00000260179.1 | 2.06 | $3.6×10^{-5}$ | 3.40 | $2.2×10^{-5}$ |
| 4857 | VARS2 | 0.62 | $3.6×10^{-5}$ | 0.27 | 0.007 |
| 4858 | RAB17 | 1.88 | $3.6×10^{-5}$ | 1.55 | 0.014 |
| 4859 | ADGB | 1.99 | $3.6×10^{-5}$ | 1.98 | 0.006 |
| 4860 | CLMP | -0.97 | $3.6×10^{-5}$ | -0.61 | $1.5×10^{-6}$ |
| 4861 | ENSG00000288007.1 | 1.61 | $3.6×10^{-5}$ | 2.59 | $2.0×10^{-4}$ |
| 4862 | MKRN2OS | 2.42 | $3.7×10^{-5}$ | 2.87 | 0.002 |
| 4863 | PRELID1P4 | 2.10 | $3.7×10^{-5}$ | 2.97 | $3.3×10^{-4}$ |
| 4864 | PAOX | -1.53 | $3.7×10^{-5}$ | -1.45 | $4.8×10^{-6}$ |
| 4865 | ENSG00000278107.1 | 1.76 | $3.7×10^{-5}$ | 1.30 | 0.042 |
| 4866 | LRRC58 | 0.47 | $3.7×10^{-5}$ | 0.33 | $1.6×10^{-4}$ |
| 4867 | DNAJC12 | 1.77 | $3.7×10^{-5}$ | 2.76 | $3.9×10^{-4}$ |
| 4868 | COPS8 | 0.71 | $3.7×10^{-5}$ | 0.69 | $4.1×10^{-6}$ |
| 4869 | GMNC | 2.23 | $3.7×10^{-5}$ | 2.90 | 0.001 |
| 4870 | VPS8 | -0.32 | $3.7×10^{-5}$ | -0.39 | $5.1×10^{-4}$ |
| 4871 | PSD3 | -1.28 | $3.7×10^{-5}$ | -1.82 | $2.3×10^{-5}$ |
| 4872 | RALB | -0.82 | $3.7×10^{-5}$ | -0.64 | $5.1×10^{-6}$ |
| 4873 | SYT7 | 0.79 | $3.7×10^{-5}$ | 0.54 | 0.028 |
| 4874 | ENSG00000267546.2 | 2.21 | $3.7×10^{-5}$ | 2.40 | $9.8×10^{-4}$ |
| 4875 | RWDD1 | 0.36 | $3.7×10^{-5}$ | 0.28 | 0.006 |
| 4876 | PPARD | -0.51 | $3.7×10^{-5}$ | -0.69 | $4.3×10^{-6}$ |
| 4877 | ENSG00000232386.9 | 1.97 | $3.7×10^{-5}$ | 1.54 | 0.005 |
| 4878 | ENSG00000237529.2 | 2.10 | $3.7×10^{-5}$ | 2.52 | 0.002 |
| 4879 | SHROOM3-AS1 | 2.01 | $3.7×10^{-5}$ | 2.73 | $3.1×10^{-4}$ |
| 4880 | FMN2 | -1.01 | $3.7×10^{-5}$ | -1.26 | $6.7×10^{-7}$ |
| 4881 | RITA1 | 0.58 | $3.8×10^{-5}$ | 0.18 | 0.101 |
| 4882 | ENSG00000226833.7 | 1.75 | $3.8×10^{-5}$ | 2.55 | 0.001 |
| 4883 | ENSG00000271918.1 | 0.97 | $3.8×10^{-5}$ | 1.73 | $1.8×10^{-4}$ |
| 4884 | HAGH | 0.61 | $3.8×10^{-5}$ | 0.39 | $5.4×10^{-4}$ |
| 4885 | ALMS1-IT1 | 1.79 | $3.8×10^{-5}$ | 1.93 | 0.002 |
| 4886 | TEX36 | 2.30 | $3.8×10^{-5}$ | 2.43 | 0.005 |
| 4887 | CAB39L | -0.63 | $3.8×10^{-5}$ | -0.46 | 0.003 |
| 4888 | SRP72 | -0.30 | $3.8×10^{-5}$ | -0.39 | $4.6×10^{-5}$ |
| 4889 | ENSG00000278600.1 | 0.80 | $3.8×10^{-5}$ | 1.05 | 0.004 |
| 4890 | C3ORF62 | 0.55 | $3.8×10^{-5}$ | 0.90 | $3.8×10^{-5}$ |
| 4891 | PIP4K2C | 0.69 | $3.8×10^{-5}$ | 0.84 | $5.5×10^{-4}$ |
| 4892 | GM2A | 0.97 | $3.8×10^{-5}$ | 0.49 | $1.1×10^{-5}$ |
| 4893 | HOXB13 | 2.15 | $3.8×10^{-5}$ | 2.40 | 0.019 |
| 4894 | ENSG00000229896.2 | 2.14 | $3.8×10^{-5}$ | 4.08 | $4.8×10^{-7}$ |
| 4895 | FBXL18 | 0.48 | $3.8×10^{-5}$ | 0.31 | 0.001 |
| 4896 | SF1 | -0.42 | $3.9×10^{-5}$ | -0.23 | 0.003 |
| 4897 | TRIM32 | 0.44 | $3.9×10^{-5}$ | 0.39 | $5.8×10^{-4}$ |

| Rank | Gene identifier | Versus all log2FC | Versus all q value | Versus healthy log2FC | Versus healthy q value |
| --- | --- | --- | --- | --- | --- |
| 4898 | IMPDH2 | 1.24 | $3.9×10^{-5}$ | 0.38 | 0.002 |
| 4899 | ENSG00000180015.12 | 0.69 | $3.9×10^{-5}$ | 0.51 | 0.044 |
| 4900 | CMC4 | 0.71 | $3.9×10^{-5}$ | 0.46 | $8.3×10^{-4}$ |
| 4901 | FLYWCH1 | 0.49 | $3.9×10^{-5}$ | 0.23 | 0.013 |
| 4902 | WEE1 | -0.63 | $3.9×10^{-5}$ | -0.59 | $1.9×10^{-4}$ |
| 4903 | ENSG00000269944.1 | 1.94 | $3.9×10^{-5}$ | 2.19 | 0.037 |
| 4904 | PRR16 | -1.45 | $3.9×10^{-5}$ | -1.56 | $2.3×10^{-7}$ |
| 4905 | CMC2 | 0.61 | $3.9×10^{-5}$ | 0.75 | $8.1×10^{-5}$ |
| 4906 | FAM114A2 | -0.64 | $3.9×10^{-5}$ | -0.99 | $3.6×10^{-6}$ |
| 4907 | ABHD6 | 0.46 | $3.9×10^{-5}$ | 0.43 | $6.8×10^{-4}$ |
| 4908 | MRAS | 0.60 | $3.9×10^{-5}$ | 0.83 | $3.5×10^{-7}$ |
| 4909 | METTL8 | -0.50 | $3.9×10^{-5}$ | -0.60 | $9.8×10^{-4}$ |
| 4910 | FGF17 | 2.26 | $4.0×10^{-5}$ | 3.17 | $1.2×10^{-4}$ |
| 4911 | RELA-DT | 0.73 | $4.0×10^{-5}$ | 0.58 | 0.006 |
| 4912 | IQGAP1 | -0.37 | $4.0×10^{-5}$ | -0.53 | $7.3×10^{-5}$ |
| 4913 | ENSG00000278177.1 | 1.36 | $4.0×10^{-5}$ | 1.96 | 0.003 |
| 4914 | ZNF112 | -0.85 | $4.0×10^{-5}$ | -0.81 | 0.001 |
| 4915 | GPANK1 | -0.39 | $4.0×10^{-5}$ | -0.32 | 0.004 |
| 4916 | ENSG00000239407.5 | -0.99 | $4.0×10^{-5}$ | -1.05 | 0.008 |
| 4917 | TNPO1 | -0.51 | $4.0×10^{-5}$ | -0.68 | $2.6×10^{-5}$ |
| 4918 | ENSG00000287870.1 | 1.83 | $4.0×10^{-5}$ | 1.57 | 0.002 |
| 4919 | STAMBP | -0.65 | $4.0×10^{-5}$ | -0.41 | $4.7×10^{-4}$ |
| 4920 | CLIP4 | -0.45 | $4.1×10^{-5}$ | -0.63 | $4.2×10^{-5}$ |
| 4921 | EGFLAM-AS1 | 1.98 | $4.1×10^{-5}$ | 2.37 | 0.012 |
| 4922 | SLC39A1 | 0.48 | $4.1×10^{-5}$ | 0.54 | $1.7×10^{-5}$ |
| 4923 | PARP8 | -1.53 | $4.1×10^{-5}$ | -0.94 | $1.5×10^{-4}$ |
| 4924 | PDE4DIPP2 | -1.04 | $4.1×10^{-5}$ | -0.41 | 0.044 |
| 4925 | PTPN22 | 1.21 | $4.2×10^{-5}$ | 0.45 | 0.076 |
| 4926 | FUCA1 | 0.96 | $4.2×10^{-5}$ | 0.71 | $1.4×10^{-4}$ |
| 4927 | ADPRM | 0.69 | $4.2×10^{-5}$ | 0.96 | $4.1×10^{-5}$ |
| 4928 | EPB41 | -0.86 | $4.2×10^{-5}$ | -1.29 | $1.4×10^{-5}$ |
| 4929 | LAMTOR2 | 0.54 | $4.2×10^{-5}$ | 0.38 | 0.002 |
| 4930 | TMEM241 | -0.69 | $4.2×10^{-5}$ | -1.02 | $1.1×10^{-5}$ |
| 4931 | TRAPPC6A | 0.65 | $4.2×10^{-5}$ | 0.51 | 0.001 |
| 4932 | LINC00960 | 0.51 | $4.2×10^{-5}$ | 0.56 | 0.012 |
| 4933 | USP12-AS2 | 1.73 | $4.2×10^{-5}$ | 1.17 | 0.043 |
| 4934 | CDK5RAP3 | 0.52 | $4.2×10^{-5}$ | 0.37 | $2.1×10^{-4}$ |
| 4935 | LPAL2 | 1.21 | $4.3×10^{-5}$ | 1.89 | $1.8×10^{-4}$ |
| 4936 | PTPN13 | -0.93 | $4.3×10^{-5}$ | -1.30 | $1.1×10^{-5}$ |
| 4937 | LINC00174 | 0.92 | $4.3×10^{-5}$ | 1.17 | $5.7×10^{-4}$ |
| 4938 | PRSS41 | 2.06 | $4.3×10^{-5}$ | 2.15 | 0.053 |
| 4939 | SNHG8 | 1.15 | $4.3×10^{-5}$ | 1.18 | $2.8×10^{-6}$ |
| 4940 | WDR4 | -0.96 | $4.3×10^{-5}$ | -0.89 | $4.2×10^{-6}$ |
| 4941 | JMJD7-PLA2G4B | 0.85 | $4.3×10^{-5}$ | 1.12 | $9.5×10^{-6}$ |
| 4942 | ALOX15P1 | 1.96 | $4.3×10^{-5}$ | 2.78 | $9.9×10^{-4}$ |
| 4943 | JMJD1C | -1.43 | $4.3×10^{-5}$ | -0.98 | $5.5×10^{-5}$ |
| 4944 | HAR1A | 1.63 | $4.4×10^{-5}$ | 1.53 | 0.001 |
| 4945 | ENSG00000289043.1 | 1.71 | $4.4×10^{-5}$ | 2.70 | 0.001 |
| 4946 | RAB11A | -0.38 | $4.4×10^{-5}$ | -0.39 | $1.4×10^{-4}$ |
| 4947 | TOMM22 | 0.32 | $4.4×10^{-5}$ | 0.27 | 0.004 |

| Rank | Gene identifier | Versus all log2FC | Versus all q value | Versus healthy log2FC | Versus healthy q value |
| --- | --- | --- | --- | --- | --- |
| 4948 | HARBI1 | -0.67 | $4.4×10^{-5}$ | -0.57 | 0.001 |
| 4949 | RBM5 | -0.37 | $4.4×10^{-5}$ | -0.21 | 0.075 |
| 4950 | ENSG00000227496.3 | 1.78 | $4.4×10^{-5}$ | 1.02 | 0.039 |
| 4951 | LRRC37A4P | -0.92 | $4.4×10^{-5}$ | -0.81 | $1.7×10^{-4}$ |
| 4952 | ESRRB | -2.67 | $4.4×10^{-5}$ | -2.31 | 0.001 |
| 4953 | GRHPR | 0.43 | $4.4×10^{-5}$ | 0.15 | 0.056 |
| 4954 | SMIM4 | 0.78 | $4.4×10^{-5}$ | 0.88 | $3.1×10^{-4}$ |
| 4955 | RPP14 | 0.42 | $4.5×10^{-5}$ | 0.45 | 0.004 |
| 4956 | ZNF114-AS1 | 2.31 | $4.5×10^{-5}$ | 2.61 | 0.001 |
| 4957 | ENSG00000279901.1 | 1.36 | $4.5×10^{-5}$ | 2.20 | $2.6×10^{-4}$ |
| 4958 | POLR3C | -0.68 | $4.5×10^{-5}$ | -0.34 | $1.5×10^{-4}$ |
| 4959 | MPZL1 | -0.62 | $4.5×10^{-5}$ | -0.35 | $7.0×10^{-4}$ |
| 4960 | SAYSD1 | 0.44 | $4.5×10^{-5}$ | 0.32 | 0.01 |
| 4961 | ENSG00000260257.2 | 1.00 | $4.5×10^{-5}$ | 0.71 | 0.037 |
| 4962 | CNBP | -0.78 | $4.5×10^{-5}$ | -0.36 | $3.7×10^{-5}$ |
| 4963 | POLR3GL | 0.68 | $4.5×10^{-5}$ | 0.47 | $2.7×10^{-4}$ |
| 4964 | EHF | 2.23 | $4.5×10^{-5}$ | 2.68 | 0.001 |
| 4965 | UBA52 | 0.44 | $4.5×10^{-5}$ | 0.42 | $4.3×10^{-4}$ |
| 4966 | DNAJC2 | -1.07 | $4.5×10^{-5}$ | -0.60 | $3.1×10^{-4}$ |
| 4967 | STAU2 | -0.68 | $4.5×10^{-5}$ | -1.07 | $4.2×10^{-6}$ |
| 4968 | ENSG00000289492.1 | 2.43 | $4.5×10^{-5}$ | 2.44 | 0.002 |
| 4969 | ZNF358 | 0.69 | $4.6×10^{-5}$ | 0.32 | 0.005 |
| 4970 | FABP4 | 2.43 | $4.6×10^{-5}$ | 2.26 | 0.003 |
| 4971 | ENSG00000262445.3 | 2.18 | $4.6×10^{-5}$ | 2.64 | 0.003 |
| 4972 | ENSG00000273391.1 | 2.01 | $4.6×10^{-5}$ | 2.44 | $3.8×10^{-4}$ |
| 4973 | SPIDR | -0.94 | $4.6×10^{-5}$ | -0.97 | $4.2×10^{-6}$ |
| 4974 | ENSG00000288695.1 | 1.40 | $4.6×10^{-5}$ | 1.38 | $9.5×10^{-4}$ |
| 4975 | STAM2 | -0.27 | $4.6×10^{-5}$ | -0.30 | 0.001 |
| 4976 | SRCAP | -0.58 | $4.6×10^{-5}$ | -0.57 | 0.003 |
| 4977 | ANG | 1.39 | $4.6×10^{-5}$ | 1.18 | $4.4×10^{-6}$ |
| 4978 | PDE6G | 1.72 | $4.6×10^{-5}$ | 0.96 | 0.009 |
| 4979 | COX17 | 0.47 | $4.6×10^{-5}$ | 0.66 | $4.6×10^{-4}$ |
| 4980 | ANGEL1 | 0.46 | $4.6×10^{-5}$ | 0.30 | 0.002 |
| 4981 | HSP90B2P | 1.51 | $4.6×10^{-5}$ | 2.00 | 0.002 |
| 4982 | ENSG00000272768.1 | 0.94 | $4.7×10^{-5}$ | 1.63 | $2.0×10^{-4}$ |
| 4983 | WWC2 | -0.73 | $4.7×10^{-5}$ | -0.57 | 0.001 |
| 4984 | HDX | -1.92 | $4.7×10^{-5}$ | -1.07 | $3.6×10^{-5}$ |
| 4985 | LINC00243 | 2.37 | $4.7×10^{-5}$ | 2.43 | 0.015 |
| 4986 | PLEKHF2 | 0.49 | $4.7×10^{-5}$ | 0.53 | $3.5×10^{-4}$ |
| 4987 | RBM12B-DT | 2.30 | $4.7×10^{-5}$ | 2.48 | 0.003 |
| 4988 | ENSG00000280157.1 | 2.16 | $4.7×10^{-5}$ | 1.53 | 0.026 |
| 4989 | ENSG00000279561.3 | 2.00 | $4.7×10^{-5}$ | 1.86 | 0.008 |
| 4990 | HSD17B1P1 | 2.49 | $4.7×10^{-5}$ | 2.70 | 0.005 |
| 4991 | USP13 | -0.77 | $4.7×10^{-5}$ | -0.95 | $9.0×10^{-5}$ |
| 4992 | CICP18 | -1.11 | $4.7×10^{-5}$ | -0.56 | 0.066 |
| 4993 | TUBE1 | 1.27 | $4.7×10^{-5}$ | 1.43 | $2.4×10^{-7}$ |
| 4994 | TRAF2 | -1.47 | $4.7×10^{-5}$ | -0.86 | $1.8×10^{-5}$ |
| 4995 | UBE2SP2 | 3.30 | $4.7×10^{-5}$ | 2.76 | 0.008 |
| 4996 | ENSG00000222000.7 | 2.40 | $4.7×10^{-5}$ | 2.98 | $1.0×10^{-4}$ |
| 4997 | CMTM1 | 1.07 | $4.7×10^{-5}$ | 0.54 | 0.011 |

| Rank | Gene identifier | Versus all log2FC | Versus all q value | Versus healthy log2FC | Versus healthy q value |
| --- | --- | --- | --- | --- | --- |
| 4998 | HDGFL2 | -0.54 | $4.7×10^{-5}$ | -0.71 | $1.3×10^{-6}$ |
| 4999 | VN1R83P | -2.20 | $4.7×10^{-5}$ | -2.61 | 0.001 |
| 5000 | ENSG00000288891.1 | 0.93 | $4.8×10^{-5}$ | 0.91 | $3.2×10^{-4}$ |
| 5001 | ENPP4 | 0.49 | $4.8×10^{-5}$ | 0.19 | 0.142 |
| 5002 | SMNDC1 | -0.31 | $4.8×10^{-5}$ | -0.25 | 0.006 |
| 5003 | SPSB1 | -1.16 | $4.8×10^{-5}$ | -0.61 | $2.9×10^{-6}$ |
| 5004 | ENSG00000274561.1 | 1.30 | $4.8×10^{-5}$ | 0.72 | 0.014 |
| 5005 | ENSG00000269226.7 | 1.05 | $4.8×10^{-5}$ | 0.80 | $1.5×10^{-4}$ |
| 5006 | NAA16 | -1.00 | $4.8×10^{-5}$ | -0.50 | 0.004 |
| 5007 | SIK1 | 2.72 | $4.8×10^{-5}$ | 4.92 | $7.7×10^{-6}$ |
| 5008 | DLEU1 | 1.05 | $4.8×10^{-5}$ | 0.69 | $5.2×10^{-4}$ |
| 5009 | STARD10 | 0.59 | $4.8×10^{-5}$ | 0.52 | 0.001 |
| 5010 | LINC01176 | 1.64 | $4.8×10^{-5}$ | 2.32 | $6.9×10^{-4}$ |
| 5011 | GPBP1 | -1.20 | $4.8×10^{-5}$ | -0.61 | $3.9×10^{-6}$ |
| 5012 | ENSG00000280010.1 | 1.40 | $4.8×10^{-5}$ | 0.99 | 0.007 |
| 5013 | ENSG00000273419.1 | 2.12 | $4.8×10^{-5}$ | 2.86 | 0.002 |
| 5014 | ENSG00000275178.1 | 1.77 | $4.8×10^{-5}$ | 0.92 | 0.039 |
| 5015 | CLN8 | 1.29 | $4.8×10^{-5}$ | 0.70 | $1.6×10^{-6}$ |
| 5016 | FBXO39 | 2.71 | $4.9×10^{-5}$ | 4.18 | $5.2×10^{-5}$ |
| 5017 | CNGA4 | 2.05 | $4.9×10^{-5}$ | 3.02 | 0.001 |
| 5018 | KIF3A | 0.60 | $4.9×10^{-5}$ | 0.36 | 0.002 |
| 5019 | ROPN1L | 1.51 | $4.9×10^{-5}$ | 0.93 | 0.009 |
| 5020 | RPL7P21 | 1.20 | $4.9×10^{-5}$ | 1.34 | $5.8×10^{-5}$ |
| 5021 | ENSG00000279441.1 | 1.61 | $4.9×10^{-5}$ | 1.71 | 0.059 |
| 5022 | ELF1 | -1.54 | $4.9×10^{-5}$ | -0.84 | $2.1×10^{-5}$ |
| 5023 | ENSG00000248234.1 | 1.97 | $4.9×10^{-5}$ | 2.44 | 0.004 |
| 5024 | FMNL3 | -0.65 | $4.9×10^{-5}$ | -0.76 | $2.5×10^{-6}$ |
| 5025 | ENSG00000229116.3 | 2.24 | $4.9×10^{-5}$ | 1.76 | 0.022 |
| 5026 | ALDH1A3 | 1.25 | $4.9×10^{-5}$ | 0.43 | $9.1×10^{-4}$ |
| 5027 | TMED2 | 0.30 | $4.9×10^{-5}$ | 0.26 | 0.013 |
| 5028 | PRR34-AS1 | 0.62 | $5.0×10^{-5}$ | 0.57 | 0.014 |
| 5029 | GPN2 | 0.43 | $5.0×10^{-5}$ | 0.64 | $3.2×10^{-6}$ |
| 5030 | MYO10 | -1.29 | $5.0×10^{-5}$ | -0.99 | $7.2×10^{-7}$ |
| 5031 | NAGLU | 0.29 | $5.0×10^{-5}$ | 0.28 | 0.006 |
| 5032 | ENSG00000261215.1 | 1.94 | $5.0×10^{-5}$ | 0.96 | 0.024 |
| 5033 | C13ORF46 | -1.45 | $5.0×10^{-5}$ | -1.05 | 0.004 |
| 5034 | YJU2B | 0.44 | $5.0×10^{-5}$ | 0.65 | $4.6×10^{-5}$ |
| 5035 | SSR3 | -0.52 | $5.0×10^{-5}$ | -0.37 | 0.003 |
| 5036 | NIPAL3 | 0.77 | $5.0×10^{-5}$ | 0.21 | 0.015 |
| 5037 | FAR2P2 | 1.55 | $5.0×10^{-5}$ | 0.60 | 0.097 |
| 5038 | MTCYBP18 | 0.94 | $5.0×10^{-5}$ | 1.00 | $5.2×10^{-6}$ |
| 5039 | WBP2 | 0.64 | $5.1×10^{-5}$ | 0.71 | $5.4×10^{-7}$ |
| 5040 | COQ5 | -0.36 | $5.1×10^{-5}$ | -0.44 | $6.8×10^{-5}$ |
| 5041 | RPAP3 | -0.71 | $5.1×10^{-5}$ | -0.40 | $3.1×10^{-4}$ |
| 5042 | ENSG00000231305.4 | 1.83 | $5.1×10^{-5}$ | 2.99 | 0.005 |
| 5043 | PSME3IP1 | -0.33 | $5.1×10^{-5}$ | -0.21 | 0.003 |
| 5044 | CNPY2 | 0.49 | $5.1×10^{-5}$ | 0.40 | 0.001 |
| 5045 | MTARC2 | 0.66 | $5.1×10^{-5}$ | 0.34 | 0.029 |
| 5046 | DYNC1LI2-DT | 1.18 | $5.1×10^{-5}$ | 1.46 | $2.0×10^{-4}$ |
| 5047 | MT-ATP6 | 0.93 | $5.2×10^{-5}$ | 0.73 | $5.3×10^{-5}$ |

| Rank | Gene identifier | Versus all log2FC | Versus all q value | Versus healthy log2FC | Versus healthy q value |
|---|---|---|---|---|---|
| 5048 | SYNJ2 | -0.71 | $5.2×10^{-5}$ | -1.12 | $2.8×10^{-7}$ |
| 5049 | TTK | -1.22 | $5.2×10^{-5}$ | -1.54 | $3.7×10^{-6}$ |
| 5050 | DCUN1D5 | -0.58 | $5.2×10^{-5}$ | -0.42 | $2.7×10^{-4}$ |
| 5051 | MOB1B | -0.48 | $5.2×10^{-5}$ | -0.39 | 0.011 |
| 5052 | PDCD11 | -0.81 | $5.2×10^{-5}$ | -0.70 | $1.2×10^{-5}$ |
| 5053 | LBX1-AS1 | 2.35 | $5.2×10^{-5}$ | 2.35 | 0.032 |
| 5054 | ENSG00000288827.1 | 1.45 | $5.2×10^{-5}$ | 2.98 | $1.1×10^{-6}$ |
| 5055 | SATB2-AS1 | 0.66 | $5.2×10^{-5}$ | 0.50 | 0.006 |
| 5056 | ENSG00000275740.1 | -0.73 | $5.2×10^{-5}$ | -0.41 | 0.178 |
| 5057 | RNF214 | -0.82 | $5.2×10^{-5}$ | -0.95 | $1.1×10^{-5}$ |
| 5058 | POMK | -0.63 | $5.2×10^{-5}$ | -0.65 | $4.0×10^{-4}$ |
| 5059 | DPYSL2 | -0.80 | $5.2×10^{-5}$ | -1.15 | $6.3×10^{-7}$ |
| 5060 | ENSG00000264116.6 | 2.27 | $5.2×10^{-5}$ | 2.40 | 0.002 |
| 5061 | KCNIP2-AS1 | 2.14 | $5.2×10^{-5}$ | 1.35 | 0.072 |
| 5062 | ZNF599 | 0.61 | $5.2×10^{-5}$ | 0.28 | 0.025 |
| 5063 | LACTB2 | -0.63 | $5.2×10^{-5}$ | -0.59 | $2.1×10^{-4}$ |
| 5064 | SMIM30 | 0.54 | $5.2×10^{-5}$ | 0.32 | 0.006 |
| 5065 | ENSG00000287051.1 | 2.45 | $5.2×10^{-5}$ | 2.54 | $7.7×10^{-4}$ |
| 5066 | SMC3 | -0.54 | $5.3×10^{-5}$ | -0.84 | $2.0×10^{-5}$ |
| 5067 | BMPR2 | -0.77 | $5.3×10^{-5}$ | -0.75 | $5.3×10^{-5}$ |
| 5068 | ABCB9 | 0.96 | $5.3×10^{-5}$ | 0.80 | $1.3×10^{-5}$ |
| 5069 | DNAJC27 | 0.53 | $5.3×10^{-5}$ | 0.59 | $1.2×10^{-4}$ |
| 5070 | NCAPG | -0.87 | $5.3×10^{-5}$ | -1.40 | $6.3×10^{-7}$ |
| 5071 | RPS11 | 0.32 | $5.3×10^{-5}$ | 0.25 | 0.01 |
| 5072 | RPS6KC1 | -1.52 | $5.3×10^{-5}$ | -1.03 | $7.7×10^{-6}$ |
| 5073 | TOP2B | -0.82 | $5.3×10^{-5}$ | -1.26 | $1.6×10^{-6}$ |
| 5074 | ZNF767P | -0.64 | $5.3×10^{-5}$ | -0.29 | 0.164 |
| 5075 | ENSG00000261840.4 | 0.92 | $5.4×10^{-5}$ | 1.40 | $2.2×10^{-4}$ |
| 5076 | LASP1 | -0.72 | $5.4×10^{-5}$ | -0.99 | $9.2×10^{-7}$ |
| 5077 | IGF2BP1 | -0.94 | $5.4×10^{-5}$ | -0.56 | 0.01 |
| 5078 | CEBPZ | -0.66 | $5.4×10^{-5}$ | -0.38 | $7.6×10^{-4}$ |
| 5079 | LLPH | 0.74 | $5.4×10^{-5}$ | 1.08 | $6.3×10^{-7}$ |
| 5080 | PFKFB2 | 1.15 | $5.4×10^{-5}$ | 0.53 | 0.001 |
| 5081 | ENSG00000271978.1 | -1.85 | $5.4×10^{-5}$ | -0.96 | 0.223 |
| 5082 | ZNF253 | -0.73 | $5.4×10^{-5}$ | -0.48 | 0.012 |
| 5083 | EMC1-AS1 | 1.26 | $5.4×10^{-5}$ | 1.29 | 0.003 |
| 5084 | ENSG00000248187.1 | 2.06 | $5.4×10^{-5}$ | 1.75 | $6.6×10^{-5}$ |
| 5085 | NDST3 | 2.25 | $5.4×10^{-5}$ | 2.18 | 0.004 |
| 5086 | ORAI3 | 0.80 | $5.4×10^{-5}$ | 0.37 | 0.001 |
| 5087 | ENSG00000233558.1 | 1.83 | $5.4×10^{-5}$ | 1.50 | 0.056 |
| 5088 | SLC7A4 | 2.09 | $5.4×10^{-5}$ | 1.45 | 0.009 |
| 5089 | JOSD1 | 0.52 | $5.4×10^{-5}$ | 0.51 | $7.8×10^{-5}$ |
| 5090 | ENSG00000287242.1 | 1.94 | $5.5×10^{-5}$ | 1.20 | 0.043 |
| 5091 | ATG4A | 0.57 | $5.5×10^{-5}$ | 0.27 | 0.044 |
| 5092 | ARHGAP18 | -1.03 | $5.5×10^{-5}$ | -1.58 | $2.2×10^{-6}$ |
| 5093 | B9D2 | 0.43 | $5.5×10^{-5}$ | 0.56 | 0.003 |
| 5094 | ZFAND4 | -1.06 | $5.5×10^{-5}$ | -0.48 | 0.096 |
| 5095 | ENSG00000272163.1 | 2.17 | $5.5×10^{-5}$ | 2.47 | $4.5×10^{-4}$ |
| 5096 | KIAA1671 | -1.09 | $5.5×10^{-5}$ | -0.91 | 0.002 |
| 5097 | GNAQ | -0.56 | $5.5×10^{-5}$ | -0.72 | $9.6×10^{-6}$ |

| Rank | Gene identifier | Versus all log2FC | Versus all q value | Versus healthy log2FC | Versus healthy q value |
|---|---|---|---|---|---|
| 5098 | CEP57L1 | -0.70 | $5.6×10^{-5}$ | -0.61 | $2.3×10^{-4}$ |
| 5099 | FAM120C | -0.93 | $5.6×10^{-5}$ | -0.55 | 0.019 |
| 5100 | SLC25A1 | 0.94 | $5.6×10^{-5}$ | 0.32 | 0.025 |
| 5101 | SLX1B-SULT1A4 | 0.71 | $5.6×10^{-5}$ | 1.41 | $5.6×10^{-5}$ |
| 5102 | ATP1B1 | 1.39 | $5.6×10^{-5}$ | 1.26 | $1.0×10^{-7}$ |
| 5103 | PRR18 | 2.33 | $5.6×10^{-5}$ | 3.44 | $3.7×10^{-4}$ |
| 5104 | TRAF3IP1 | -0.53 | $5.6×10^{-5}$ | -0.65 | $1.2×10^{-5}$ |
| 5105 | GSPT2 | 0.43 | $5.7×10^{-5}$ | 0.41 | $8.9×10^{-4}$ |
| 5106 | TBC1D15 | -1.16 | $5.7×10^{-5}$ | -0.85 | $2.6×10^{-5}$ |
| 5107 | NXPH4 | 0.86 | $5.7×10^{-5}$ | 1.10 | $7.5×10^{-4}$ |
| 5108 | DCUN1D1 | -0.41 | $5.7×10^{-5}$ | -0.22 | 0.031 |
| 5109 | SLC9A7P1 | 1.58 | $5.7×10^{-5}$ | 1.08 | 0.027 |
| 5110 | ENSG00000249635.1 | -2.01 | $5.7×10^{-5}$ | -1.80 | 0.032 |
| 5111 | CCDC191 | -0.92 | $5.7×10^{-5}$ | -1.10 | $1.6×10^{-4}$ |
| 5112 | METTL6 | -0.31 | $5.7×10^{-5}$ | -0.29 | 0.011 |
| 5113 | SMAGP | -0.59 | $5.7×10^{-5}$ | -0.65 | $2.6×10^{-4}$ |
| 5114 | SPANXA2-OT1 | 1.31 | $5.8×10^{-5}$ | 0.61 | 0.074 |
| 5115 | PRELID1P1 | 0.67 | $5.8×10^{-5}$ | 0.64 | 0.063 |
| 5116 | IRX3 | 0.48 | $5.8×10^{-5}$ | 0.45 | $9.9×10^{-4}$ |
| 5117 | ZNF587B | -0.67 | $5.8×10^{-5}$ | -0.34 | 0.051 |
| 5118 | VEZF1 | -0.62 | $5.8×10^{-5}$ | -0.41 | $5.2×10^{-4}$ |
| 5119 | ENSG00000286938.1 | 1.96 | $5.8×10^{-5}$ | 2.25 | 0.001 |
| 5120 | HSPA1L | -0.77 | $5.8×10^{-5}$ | -0.82 | $2.1×10^{-4}$ |
| 5121 | ENSG00000279592.1 | 1.90 | $5.9×10^{-5}$ | 2.82 | $6.5×10^{-5}$ |
| 5122 | BTN1A1 | 2.10 | $5.9×10^{-5}$ | 2.79 | 0.002 |
| 5123 | ARHGAP9 | 2.64 | $5.9×10^{-5}$ | 4.47 | $8.7×10^{-6}$ |
| 5124 | ENSG00000233060.1 | 1.91 | $5.9×10^{-5}$ | 2.22 | 0.013 |
| 5125 | MAP4 | -0.46 | $5.9×10^{-5}$ | -0.57 | $1.9×10^{-6}$ |
| 5126 | SERPIND1 | 2.31 | $5.9×10^{-5}$ | 3.09 | $6.4×10^{-4}$ |
| 5127 | UEVLD | -0.56 | $5.9×10^{-5}$ | -0.34 | 0.008 |
| 5128 | SDHAF2 | -0.36 | $5.9×10^{-5}$ | -0.30 | 0.002 |
| 5129 | SLC25A13 | -1.31 | $5.9×10^{-5}$ | -0.98 | $1.4×10^{-5}$ |
| 5130 | SLC35G1 | 0.49 | $6.0×10^{-5}$ | 0.29 | 0.099 |
| 5131 | HACD2 | 0.74 | $6.0×10^{-5}$ | 0.25 | 0.002 |
| 5132 | H4C4 | 2.11 | $6.0×10^{-5}$ | 1.37 | 0.036 |
| 5133 | SEMA6A-AS1 | -1.89 | $6.0×10^{-5}$ | -2.04 | 0.007 |
| 5134 | ENSG00000275580.1 | -2.01 | $6.0×10^{-5}$ | -2.37 | 0.004 |
| 5135 | RASSF1-AS1 | 1.52 | $6.0×10^{-5}$ | 2.04 | 0.003 |
| 5136 | DLGAP1-AS2 | 1.24 | $6.0×10^{-5}$ | 1.87 | $1.4×10^{-5}$ |
| 5137 | PSG7 | 2.39 | $6.0×10^{-5}$ | 3.79 | $1.5×10^{-4}$ |
| 5138 | KCNN4 | 1.22 | $6.0×10^{-5}$ | 0.68 | $9.0×10^{-4}$ |
| 5139 | PEX3 | -0.45 | $6.1×10^{-5}$ | -0.48 | 0.005 |
| 5140 | ENSG00000228327.4 | -1.05 | $6.1×10^{-5}$ | -0.31 | 0.045 |
| 5141 | CXCR2 | 1.91 | $6.1×10^{-5}$ | 2.20 | 0.007 |
| 5142 | SECISBP2L | -0.55 | $6.1×10^{-5}$ | -0.24 | 0.154 |
| 5143 | ENSG00000204745.4 | -1.22 | $6.1×10^{-5}$ | -0.94 | 0.073 |
| 5144 | NABP2 | 0.57 | $6.1×10^{-5}$ | 0.12 | 0.345 |
| 5145 | TLCD5 | 0.37 | $6.1×10^{-5}$ | 0.48 | 0.003 |
| 5146 | ALG1L | 1.73 | $6.1×10^{-5}$ | 2.40 | $8.5×10^{-4}$ |
| 5147 | ZNF577 | 0.65 | $6.1×10^{-5}$ | 0.70 | $2.3×10^{-5}$ |

| Rank | Gene identifier | Versus all log2FC | Versus all q value | Versus healthy log2FC | Versus healthy q value |
| --- | --- | --- | --- | --- | --- |
| 5148 | STXBP5 | -0.65 | $6.2×10^{-5}$ | -0.97 | $4.1×10^{-5}$ |
| 5149 | SRPK1 | -0.39 | $6.2×10^{-5}$ | -0.37 | $4.4×10^{-4}$ |
| 5150 | MIA2 | -0.85 | $6.2×10^{-5}$ | -0.51 | $4.6×10^{-4}$ |
| 5151 | ENSG00000286234.1 | 2.16 | $6.2×10^{-5}$ | 1.91 | 0.024 |
| 5152 | ZPR1 | 0.87 | $6.2×10^{-5}$ | 1.31 | $8.7×10^{-6}$ |
| 5153 | SGMS1-AS1 | 0.69 | $6.3×10^{-5}$ | 0.34 | 0.055 |
| 5154 | AKAP1 | 0.52 | $6.3×10^{-5}$ | 0.33 | 0.002 |
| 5155 | ENSG00000276223.1 | 1.45 | $6.3×10^{-5}$ | 1.95 | 0.003 |
| 5156 | FSTL3 | 1.11 | $6.3×10^{-5}$ | 1.60 | $1.9×10^{-5}$ |
| 5157 | RCVRN | 1.64 | $6.3×10^{-5}$ | 1.68 | 0.015 |
| 5158 | ST3GAL4 | 0.44 | $6.3×10^{-5}$ | 0.39 | 0.003 |
| 5159 | PFDN5 | 0.36 | $6.3×10^{-5}$ | 0.34 | 0.002 |
| 5160 | RPL32P27 | 2.04 | $6.3×10^{-5}$ | 2.47 | 0.002 |
| 5161 | SRSF1 | -0.83 | $6.3×10^{-5}$ | -0.79 | $1.6×10^{-6}$ |
| 5162 | ENSG00000234160.1 | 1.44 | $6.3×10^{-5}$ | 0.51 | 0.079 |
| 5163 | XRCC1 | -0.50 | $6.4×10^{-5}$ | -0.50 | $3.7×10^{-5}$ |
| 5164 | SLC29A3 | 0.56 | $6.4×10^{-5}$ | 0.74 | $6.1×10^{-5}$ |
| 5165 | ENSG00000227946.2 | 0.80 | $6.4×10^{-5}$ | 0.52 | 0.138 |
| 5166 | DCTN6 | 0.44 | $6.4×10^{-5}$ | 0.52 | $9.8×10^{-5}$ |
| 5167 | ARFGAP2 | -0.26 | $6.4×10^{-5}$ | -0.25 | 0.017 |
| 5168 | ENSG00000286529.1 | 2.15 | $6.4×10^{-5}$ | 1.81 | 0.034 |
| 5169 | ITGAX | 1.74 | $6.4×10^{-5}$ | 1.86 | 0.003 |
| 5170 | ENSG00000265542.5 | 2.02 | $6.4×10^{-5}$ | 2.06 | 0.018 |
| 5171 | EVC | -0.68 | $6.4×10^{-5}$ | -0.68 | $2.2×10^{-4}$ |
| 5172 | ATXN7L3B | 0.29 | $6.4×10^{-5}$ | 0.30 | 0.002 |
| 5173 | LINC02693 | 0.90 | $6.4×10^{-5}$ | 1.02 | $7.2×10^{-8}$ |
| 5174 | DNAJB1 | 0.85 | $6.5×10^{-5}$ | 0.66 | $1.0×10^{-5}$ |
| 5175 | FAAP20 | 0.46 | $6.5×10^{-5}$ | 0.29 | 0.013 |
| 5176 | ENSG00000244349.1 | 2.11 | $6.5×10^{-5}$ | 1.71 | 0.053 |
| 5177 | ZNF143 | -0.56 | $6.5×10^{-5}$ | -0.38 | 0.003 |
| 5178 | RPL12P37 | 2.22 | $6.5×10^{-5}$ | 2.69 | 0.001 |
| 5179 | ABCB6 | 0.83 | $6.5×10^{-5}$ | 0.41 | 0.002 |
| 5180 | TOM1L1 | -0.54 | $6.5×10^{-5}$ | -0.73 | $6.9×10^{-7}$ |
| 5181 | LINC00973 | 1.99 | $6.5×10^{-5}$ | 1.82 | $9.1×10^{-5}$ |
| 5182 | KIF14 | -0.89 | $6.5×10^{-5}$ | -1.22 | $2.9×10^{-6}$ |
| 5183 | BRD2 | -0.54 | $6.5×10^{-5}$ | -0.24 | 0.005 |
| 5184 | KHDC1-AS1 | 0.86 | $6.6×10^{-5}$ | 0.49 | 0.002 |
| 5185 | FIBCD1 | 0.87 | $6.6×10^{-5}$ | 0.97 | 0.007 |
| 5186 | SOS1 | -0.80 | $6.6×10^{-5}$ | -0.90 | $5.0×10^{-4}$ |
| 5187 | C11ORF52 | 2.53 | $6.6×10^{-5}$ | 4.85 | $3.8×10^{-5}$ |
| 5188 | TSPAN6 | 0.78 | $6.6×10^{-5}$ | 0.55 | $6.2×10^{-5}$ |
| 5189 | CCR10 | 0.94 | $6.6×10^{-5}$ | 0.75 | 0.005 |
| 5190 | SMC6 | -0.93 | $6.6×10^{-5}$ | -0.87 | $8.5×10^{-6}$ |
| 5191 | ZNF93 | -0.87 | $6.6×10^{-5}$ | -0.91 | 0.002 |
| 5192 | METTL27 | 0.66 | $6.6×10^{-5}$ | 0.20 | 0.142 |
| 5193 | PSMD10 | 0.39 | $6.7×10^{-5}$ | 0.20 | 0.035 |
| 5194 | LINC00592 | 2.58 | $6.7×10^{-5}$ | 3.29 | $3.8×10^{-5}$ |
| 5195 | CFAP97D1 | 2.15 | $6.7×10^{-5}$ | 3.29 | $3.9×10^{-4}$ |
| 5196 | ABCA1 | -1.04 | $6.7×10^{-5}$ | -0.54 | 0.038 |
| 5197 | MANF | 0.70 | $6.7×10^{-5}$ | 1.09 | $2.7×10^{-5}$ |

| Rank | Gene identifier | Versus all log2FC | Versus all q value | Versus healthy log2FC | Versus healthy q value |
|---|---|---|---|---|---|
| 5198 | ZNF45 | -0.75 | $6.7×10^{-5}$ | -0.66 | $3.5×10^{-4}$ |
| 5199 | ENSG00000259985.1 | 1.46 | $6.7×10^{-5}$ | 0.67 | 0.045 |
| 5200 | ENSG00000286373.1 | 1.85 | $6.7×10^{-5}$ | 1.05 | 0.074 |
| 5201 | GDPD3 | 1.07 | $6.7×10^{-5}$ | 1.23 | $9.1×10^{-4}$ |
| 5202 | AEN | 0.91 | $6.8×10^{-5}$ | 1.25 | $1.3×10^{-6}$ |
| 5203 | HSD17B11 | -0.42 | $6.8×10^{-5}$ | -0.33 | 0.002 |
| 5204 | TOR3A | 0.88 | $6.8×10^{-5}$ | 0.73 | $6.0×10^{-4}$ |
| 5205 | NDUFAF6 | 0.59 | $6.8×10^{-5}$ | 0.20 | 0.183 |
| 5206 | ETV6 | -1.29 | $6.8×10^{-5}$ | -0.67 | $2.4×10^{-4}$ |
| 5207 | C9ORF85 | -0.34 | $6.8×10^{-5}$ | -0.20 | 0.052 |
| 5208 | ENSG00000286289.1 | 2.32 | $6.9×10^{-5}$ | 3.30 | $6.4×10^{-4}$ |
| 5209 | FAM72A | -0.91 | $6.9×10^{-5}$ | -0.43 | 0.048 |
| 5210 | ITFG2 | -0.45 | $6.9×10^{-5}$ | -0.56 | $1.5×10^{-4}$ |
| 5211 | TRIM24 | -0.65 | $6.9×10^{-5}$ | -0.97 | $1.2×10^{-5}$ |
| 5212 | COQ8B | -0.67 | $6.9×10^{-5}$ | -0.91 | $3.2×10^{-6}$ |
| 5213 | MYCT1 | 3.23 | $7.0×10^{-5}$ | 4.58 | $4.3×10^{-6}$ |
| 5214 | PIGC | 0.49 | $7.0×10^{-5}$ | 0.46 | 0.002 |
| 5215 | ENSG00000275778.2 | -1.31 | $7.0×10^{-5}$ | -0.89 | 0.131 |
| 5216 | ENSG00000286511.1 | 1.27 | $7.0×10^{-5}$ | 1.97 | $3.0×10^{-4}$ |
| 5217 | SGK2 | 1.69 | $7.0×10^{-5}$ | 1.36 | 0.011 |
| 5218 | UNC5CL | 1.73 | $7.0×10^{-5}$ | 1.71 | 0.04 |
| 5219 | EIF5AL1 | 0.45 | $7.0×10^{-5}$ | 0.21 | 0.199 |
| 5220 | SSUH2 | 1.97 | $7.0×10^{-5}$ | 2.61 | $4.6×10^{-4}$ |
| 5221 | SCLT1 | -1.69 | $7.1×10^{-5}$ | -1.14 | $1.4×10^{-6}$ |
| 5222 | WFIKKN1 | 1.71 | $7.1×10^{-5}$ | 2.13 | $2.4×10^{-4}$ |
| 5223 | TMEM258 | 0.34 | $7.1×10^{-5}$ | 0.47 | $5.7×10^{-4}$ |
| 5224 | RRAD | 1.94 | $7.1×10^{-5}$ | 3.13 | $3.9×10^{-6}$ |
| 5225 | MT-RNR2 | 0.45 | $7.1×10^{-5}$ | 0.70 | $8.7×10^{-6}$ |
| 5226 | CATSPERE | -1.33 | $7.1×10^{-5}$ | -0.94 | 0.053 |
| 5227 | ENSG00000285755.2 | -2.24 | $7.1×10^{-5}$ | -1.35 | 0.1 |
| 5228 | AATF | -0.59 | $7.1×10^{-5}$ | -0.41 | $7.8×10^{-5}$ |
| 5229 | FNIP2 | -1.35 | $7.1×10^{-5}$ | -0.79 | $9.6×10^{-4}$ |
| 5230 | SLC27A5 | 0.97 | $7.1×10^{-5}$ | 0.36 | 0.195 |
| 5231 | TAF10 | 0.39 | $7.1×10^{-5}$ | 0.19 | 0.032 |
| 5232 | S1PR3 | 0.75 | $7.1×10^{-5}$ | 0.87 | $3.1×10^{-5}$ |
| 5233 | ENSG00000289141.1 | 2.17 | $7.1×10^{-5}$ | 2.70 | $5.1×10^{-4}$ |
| 5234 | FHIP2A | -0.73 | $7.2×10^{-5}$ | -0.65 | $4.1×10^{-4}$ |
| 5235 | CIDECP1 | 0.69 | $7.2×10^{-5}$ | 0.96 | $1.0×10^{-4}$ |
| 5236 | ENSG00000275198.1 | 1.80 | $7.2×10^{-5}$ | 1.10 | 0.022 |
| 5237 | CD79A | 1.43 | $7.2×10^{-5}$ | 0.85 | 0.115 |
| 5238 | PITRM1-AS1 | -1.62 | $7.3×10^{-5}$ | -1.05 | 0.146 |
| 5239 | ENSG00000284882.1 | 1.79 | $7.3×10^{-5}$ | 2.36 | $7.4×10^{-4}$ |
| 5240 | ENSG00000270804.1 | -0.75 | $7.3×10^{-5}$ | -0.83 | 0.004 |
| 5241 | PPP1R11 | 0.48 | $7.3×10^{-5}$ | 0.47 | $1.4×10^{-4}$ |
| 5242 | HSPB8 | 1.28 | $7.3×10^{-5}$ | 1.62 | $2.5×10^{-7}$ |
| 5243 | MAPK1 | -0.30 | $7.3×10^{-5}$ | -0.44 | $1.2×10^{-5}$ |
| 5244 | NBEA | -1.05 | $7.3×10^{-5}$ | -1.25 | $1.6×10^{-4}$ |
| 5245 | BICD1 | -0.86 | $7.3×10^{-5}$ | -0.89 | $2.5×10^{-5}$ |
| 5246 | ENSG00000282772.1 | 1.84 | $7.3×10^{-5}$ | 1.34 | 0.027 |
| 5247 | ETFRF1 | 0.50 | $7.3×10^{-5}$ | 0.20 | 0.177 |

| Rank | Gene identifier | Versus all log2FC | Versus all q value | Versus healthy log2FC | Versus healthy q value |
|---|---|---|---|---|---|
| 5248 | CACNA1C-AS1 | 2.11 | $7.3×10^{-5}$ | 1.83 | 0.025 |
| 5249 | AKNA | -0.60 | $7.3×10^{-5}$ | -0.44 | $3.9×10^{-5}$ |
| 5250 | ATP5PD | 0.37 | $7.4×10^{-5}$ | 0.36 | 0.001 |
| 5251 | RPL23AP42 | 0.36 | $7.4×10^{-5}$ | 0.49 | $7.0×10^{-5}$ |
| 5252 | NQO2 | -0.43 | $7.4×10^{-5}$ | -0.63 | $2.1×10^{-5}$ |
| 5253 | ENSG00000243225.2 | 1.81 | $7.4×10^{-5}$ | 2.25 | 0.003 |
| 5254 | MRFAP1L1 | 0.53 | $7.4×10^{-5}$ | 0.45 | $5.6×10^{-5}$ |
| 5255 | ZNF567 | -0.76 | $7.4×10^{-5}$ | -0.52 | 0.008 |
| 5256 | UBE3B | -0.45 | $7.4×10^{-5}$ | -0.66 | $1.1×10^{-5}$ |
| 5257 | AGPAT4 | -0.50 | $7.5×10^{-5}$ | -0.38 | 0.016 |
| 5258 | TMCC1 | -0.53 | $7.5×10^{-5}$ | -0.58 | 0.001 |
| 5259 | CHD4 | -0.87 | $7.5×10^{-5}$ | -0.87 | $2.3×10^{-4}$ |
| 5260 | EPS8 | -0.78 | $7.5×10^{-5}$ | -0.87 | $3.8×10^{-7}$ |
| 5261 | SLC38A3 | 2.24 | $7.5×10^{-5}$ | 2.69 | $7.7×10^{-4}$ |
| 5262 | ENSG00000227896.2 | 0.96 | $7.5×10^{-5}$ | 0.89 | 0.024 |
| 5263 | DNAJC28 | 1.05 | $7.5×10^{-5}$ | 0.48 | 0.01 |
| 5264 | OTUD4 | -1.34 | $7.6×10^{-5}$ | -0.63 | $2.2×10^{-4}$ |
| 5265 | C17ORF49 | 0.50 | $7.6×10^{-5}$ | 0.47 | 0.001 |
| 5266 | ENSG00000288964.1 | 1.73 | $7.6×10^{-5}$ | 0.97 | 0.152 |
| 5267 | ENSG00000269091.6 | 2.20 | $7.6×10^{-5}$ | 2.82 | $9.1×10^{-4}$ |
| 5268 | IL1R1 | -0.74 | $7.6×10^{-5}$ | -0.41 | 0.062 |
| 5269 | ENSG00000287826.1 | 0.85 | $7.6×10^{-5}$ | 0.76 | 0.005 |
| 5270 | MT-ND5 | 0.76 | $7.6×10^{-5}$ | 0.67 | $4.3×10^{-4}$ |
| 5271 | ENSG00000260118.1 | -2.17 | $7.6×10^{-5}$ | -1.99 | 0.025 |
| 5272 | TIGD3 | 1.63 | $7.7×10^{-5}$ | 2.31 | $9.9×10^{-4}$ |
| 5273 | ARNT | -0.69 | $7.7×10^{-5}$ | -1.00 | $7.7×10^{-6}$ |
| 5274 | RANBP10 | -0.53 | $7.7×10^{-5}$ | -0.40 | $4.5×10^{-4}$ |
| 5275 | AAAS | 0.51 | $7.7×10^{-5}$ | 0.28 | 0.004 |
| 5276 | BBS5 | 0.38 | $7.7×10^{-5}$ | 0.36 | 0.001 |
| 5277 | SNRPD1 | -0.59 | $7.7×10^{-5}$ | -0.55 | $4.4×10^{-5}$ |
| 5278 | PSIP1 | -0.62 | $7.7×10^{-5}$ | -0.90 | $7.9×10^{-7}$ |
| 5279 | MAP9 | 0.70 | $7.7×10^{-5}$ | 0.49 | $6.6×10^{-4}$ |
| 5280 | PUS7 | -1.06 | $7.7×10^{-5}$ | -0.59 | $7.1×10^{-4}$ |
| 5281 | SIPA1 | -1.22 | $7.7×10^{-5}$ | -1.29 | $3.4×10^{-7}$ |
| 5282 | ENSG00000277459.1 | 1.74 | $7.7×10^{-5}$ | 3.36 | $5.2×10^{-5}$ |
| 5283 | ENSG00000279711.1 | 2.22 | $7.8×10^{-5}$ | 3.39 | 0.002 |
| 5284 | SLC25A41 | 2.10 | $7.8×10^{-5}$ | 2.03 | 0.029 |
| 5285 | AFTPH | -0.48 | $7.8×10^{-5}$ | -0.28 | 0.012 |
| 5286 | CERNA1 | 1.15 | $7.8×10^{-5}$ | 0.82 | 0.009 |
| 5287 | CAPN11 | 2.21 | $7.8×10^{-5}$ | 2.89 | $2.7×10^{-4}$ |
| 5288 | EXOC6 | -1.38 | $7.8×10^{-5}$ | -0.77 | 0.024 |
| 5289 | CD24 | 1.53 | $7.8×10^{-5}$ | 1.54 | 0.041 |
| 5290 | WDR53 | 0.41 | $7.8×10^{-5}$ | 0.38 | 0.007 |
| 5291 | NSMCE4A | -0.88 | $7.8×10^{-5}$ | -1.04 | $9.4×10^{-6}$ |
| 5292 | EPS15L1 | -0.51 | $7.8×10^{-5}$ | -0.73 | $6.6×10^{-6}$ |
| 5293 | UBA3 | -0.51 | $7.9×10^{-5}$ | -0.46 | $8.4×10^{-4}$ |
| 5294 | FAM86B2 | 1.72 | $7.9×10^{-5}$ | 1.24 | $9.8×10^{-4}$ |
| 5295 | ZBED5 | -0.57 | $7.9×10^{-5}$ | -0.64 | $7.7×10^{-4}$ |
| 5296 | H3C13 | 1.82 | $7.9×10^{-5}$ | 3.21 | $8.6×10^{-5}$ |
| 5297 | GRK5 | -0.80 | $7.9×10^{-5}$ | -0.74 | $1.6×10^{-5}$ |

| Rank | Gene identifier | Versus all log2FC | Versus all q value | Versus healthy log2FC | Versus healthy q value |
| --- | --- | --- | --- | --- | --- |
| 5298 | GFUS | 0.59 | $7.9×10^{-5}$ | 0.34 | 0.014 |
| 5299 | SLC35E3 | 0.32 | $7.9×10^{-5}$ | 0.17 | 0.095 |
| 5300 | SPCS1 | 0.62 | $7.9×10^{-5}$ | 0.50 | $3.9×10^{-4}$ |
| 5301 | EPB41L3 | -0.74 | $7.9×10^{-5}$ | -0.87 | $2.3×10^{-6}$ |
| 5302 | ENSG00000256616.3 | 2.14 | $7.9×10^{-5}$ | 0.87 | 0.05 |
| 5303 | SLC25A5 | 0.65 | $7.9×10^{-5}$ | 0.32 | 0.002 |
| 5304 | MORF4L1 | -0.64 | $7.9×10^{-5}$ | -0.91 | $6.8×10^{-6}$ |
| 5305 | ENSG00000256084.1 | 2.71 | $7.9×10^{-5}$ | 3.67 | $7.7×10^{-6}$ |
| 5306 | RNMT | -0.92 | $7.9×10^{-5}$ | -0.67 | $2.4×10^{-4}$ |
| 5307 | CRELD1 | 0.42 | $8.0×10^{-5}$ | 0.51 | $3.9×10^{-4}$ |
| 5308 | OR1J4 | 1.53 | $8.0×10^{-5}$ | 0.78 | 0.067 |
| 5309 | TFAM | 0.71 | $8.0×10^{-5}$ | 0.97 | $7.5×10^{-7}$ |
| 5310 | TMEM9B | 0.70 | $8.0×10^{-5}$ | 0.64 | $6.1×10^{-6}$ |
| 5311 | RAB3IP | 0.83 | $8.0×10^{-5}$ | 1.03 | $2.1×10^{-4}$ |
| 5312 | ENSG00000269802.1 | 1.87 | $8.0×10^{-5}$ | 2.35 | 0.007 |
| 5313 | METAP2 | -0.32 | $8.0×10^{-5}$ | -0.46 | $3.5×10^{-5}$ |
| 5314 | BOP1 | 0.73 | $8.1×10^{-5}$ | 0.23 | 0.123 |
| 5315 | VRK2 | -1.06 | $8.1×10^{-5}$ | -0.99 | $8.0×10^{-6}$ |
| 5316 | POM121 | -0.36 | $8.1×10^{-5}$ | -0.30 | 0.011 |
| 5317 | ENSG00000277182.1 | 1.43 | $8.1×10^{-5}$ | 1.20 | 0.013 |
| 5318 | RNF113A | 0.65 | $8.1×10^{-5}$ | 0.94 | $9.6×10^{-6}$ |
| 5319 | CDYL2 | -0.91 | $8.1×10^{-5}$ | -0.35 | 0.007 |
| 5320 | POU5F1 | 2.49 | $8.1×10^{-5}$ | 4.08 | $2.5×10^{-5}$ |
| 5321 | PAQR9-AS1 | 2.01 | $8.1×10^{-5}$ | 1.14 | 0.051 |
| 5322 | SH3GLB1 | -0.76 | $8.1×10^{-5}$ | -0.70 | $2.5×10^{-5}$ |
| 5323 | ZNF702P | 0.65 | $8.1×10^{-5}$ | 0.87 | $2.9×10^{-5}$ |
| 5324 | ZNF474 | 1.62 | $8.1×10^{-5}$ | 1.79 | $2.5×10^{-4}$ |
| 5325 | LPGAT1 | -0.40 | $8.1×10^{-5}$ | -0.53 | $5.7×10^{-4}$ |
| 5326 | ENSG00000267260.3 | 1.95 | $8.2×10^{-5}$ | 1.17 | 0.094 |
| 5327 | PAIP2B | 1.40 | $8.2×10^{-5}$ | 0.56 | 0.063 |
| 5328 | KHDC1 | 0.73 | $8.2×10^{-5}$ | 0.39 | 0.019 |
| 5329 | TMEM184A | 1.06 | $8.3×10^{-5}$ | 1.13 | 0.006 |
| 5330 | PLPP6 | 0.71 | $8.3×10^{-5}$ | 0.55 | $3.8×10^{-4}$ |
| 5331 | SYT15 | -2.69 | $8.3×10^{-5}$ | -2.72 | 0.003 |
| 5332 | GSTM3 | 0.54 | $8.3×10^{-5}$ | 0.39 | $6.0×10^{-4}$ |
| 5333 | SMKR1 | 1.42 | $8.3×10^{-5}$ | 0.92 | 0.005 |
| 5334 | RPS28P7 | 0.65 | $8.3×10^{-5}$ | 1.32 | $2.9×10^{-6}$ |
| 5335 | ZNF251 | 0.51 | $8.3×10^{-5}$ | 0.39 | $5.1×10^{-4}$ |
| 5336 | GTF3C4 | -0.39 | $8.4×10^{-5}$ | -0.34 | 0.002 |
| 5337 | HIVEP3 | 0.91 | $8.4×10^{-5}$ | 0.86 | $4.2×10^{-4}$ |
| 5338 | TUBGCP3 | -0.62 | $8.4×10^{-5}$ | -0.86 | $4.0×10^{-5}$ |
| 5339 | CDCA2 | -0.66 | $8.5×10^{-5}$ | -0.99 | $2.0×10^{-6}$ |
| 5340 | PNMA6A | 1.00 | $8.5×10^{-5}$ | 0.78 | $4.6×10^{-5}$ |
| 5341 | FURIN | 0.57 | $8.5×10^{-5}$ | 0.52 | $9.9×10^{-6}$ |
| 5342 | TTC39B | -1.29 | $8.5×10^{-5}$ | -0.77 | $7.7×10^{-5}$ |
| 5343 | ENSG00000233170.4 | 1.12 | $8.5×10^{-5}$ | 1.23 | 0.001 |
| 5344 | CELF1 | -0.63 | $8.5×10^{-5}$ | -0.30 | 0.007 |
| 5345 | ENSG00000280128.1 | -0.68 | $8.5×10^{-5}$ | -0.59 | 0.002 |
| 5346 | ABHD14A | 0.76 | $8.5×10^{-5}$ | 0.42 | $9.0×10^{-4}$ |
| 5347 | MAPKAPK2 | -0.43 | $8.5×10^{-5}$ | -0.26 | 0.012 |

| Rank | Gene identifier | Versus all log2FC | Versus all q value | Versus healthy log2FC | Versus healthy q value |
|---|---|---|---|---|---|
| 5348 | UFL1 | -0.69 | $8.6×10^{-5}$ | -1.04 | $5.1×10^{-5}$ |
| 5349 | ZNF586 | -0.87 | $8.6×10^{-5}$ | -0.57 | 0.002 |
| 5350 | ENSG00000286861.1 | 1.52 | $8.6×10^{-5}$ | 2.09 | 0.004 |
| 5351 | TIAL1 | -0.38 | $8.6×10^{-5}$ | -0.32 | 0.001 |
| 5352 | ZNF398 | -0.49 | $8.6×10^{-5}$ | -0.55 | $9.7×10^{-4}$ |
| 5353 | LRCH1 | -1.38 | $8.6×10^{-5}$ | -0.92 | $3.5×10^{-5}$ |
| 5354 | BEX5 | 1.91 | $8.6×10^{-5}$ | 2.50 | 0.006 |
| 5355 | ENSG00000272267.2 | 1.73 | $8.6×10^{-5}$ | 3.47 | $1.1×10^{-4}$ |
| 5356 | ENSG00000283175.1 | 0.83 | $8.6×10^{-5}$ | 0.60 | $8.6×10^{-4}$ |
| 5357 | TRABD | 0.50 | $8.7×10^{-5}$ | 0.37 | 0.008 |
| 5358 | GAS8 | 0.40 | $8.7×10^{-5}$ | 0.35 | 0.001 |
| 5359 | BEAN1-AS1 | 1.91 | $8.7×10^{-5}$ | 1.80 | 0.022 |
| 5360 | NDN | 0.95 | $8.7×10^{-5}$ | 0.72 | 0.005 |
| 5361 | INPPL1 | 0.52 | $8.7×10^{-5}$ | 0.42 | $2.9×10^{-6}$ |
| 5362 | GOLGA3 | -0.54 | $8.7×10^{-5}$ | -0.79 | $1.2×10^{-5}$ |
| 5363 | ENSG00000259178.1 | 1.95 | $8.7×10^{-5}$ | 2.21 | 0.021 |
| 5364 | WDFY4 | 1.32 | $8.7×10^{-5}$ | 1.31 | $4.2×10^{-4}$ |
| 5365 | ENSG00000223829.6 | 2.13 | $8.8×10^{-5}$ | 2.77 | 0.003 |
| 5366 | NDUFS3 | 0.42 | $8.8×10^{-5}$ | 0.13 | 0.235 |
| 5367 | DENND2B | -0.74 | $8.8×10^{-5}$ | -0.75 | $1.5×10^{-4}$ |
| 5368 | TP53TG1 | 0.80 | $8.8×10^{-5}$ | 0.28 | 0.021 |
| 5369 | MMP28 | 1.97 | $8.8×10^{-5}$ | 2.40 | $7.0×10^{-4}$ |
| 5370 | C11ORF86 | 2.38 | $8.8×10^{-5}$ | 4.12 | $2.3×10^{-4}$ |
| 5371 | TASOR2 | -0.78 | $8.8×10^{-5}$ | -0.37 | 0.005 |
| 5372 | TENM4 | -0.99 | $8.9×10^{-5}$ | -1.60 | $1.7×10^{-6}$ |
| 5373 | TYW1 | -0.41 | $8.9×10^{-5}$ | -0.54 | $1.3×10^{-4}$ |
| 5374 | MUC13 | 2.25 | $8.9×10^{-5}$ | 4.41 | $3.7×10^{-5}$ |
| 5375 | POM121L9P | 2.11 | $8.9×10^{-5}$ | 2.57 | 0.007 |
| 5376 | CUZD1 | 2.09 | $8.9×10^{-5}$ | 1.52 | 0.035 |
| 5377 | CNN2P9 | -1.83 | $8.9×10^{-5}$ | -2.52 | $1.1×10^{-4}$ |
| 5378 | BOLA2B | 0.90 | $8.9×10^{-5}$ | 1.07 | 0.004 |
| 5379 | EXOSC2 | 0.42 | $8.9×10^{-5}$ | 0.48 | $3.9×10^{-5}$ |
| 5380 | GTF2F2 | -0.61 | $8.9×10^{-5}$ | -0.60 | $1.5×10^{-5}$ |
| 5381 | OPTN | -1.15 | $8.9×10^{-5}$ | -0.71 | $6.7×10^{-6}$ |
| 5382 | DPCD | 0.46 | $8.9×10^{-5}$ | 0.17 | 0.132 |
| 5383 | ZNF529 | -0.81 | $9.0×10^{-5}$ | -0.48 | 0.002 |
| 5384 | IFI16 | -1.66 | $9.0×10^{-5}$ | -0.85 | $3.6×10^{-5}$ |
| 5385 | BAMBI | 2.10 | $9.0×10^{-5}$ | 3.85 | $3.7×10^{-5}$ |
| 5386 | BTBD10 | -0.36 | $9.0×10^{-5}$ | -0.39 | $3.6×10^{-4}$ |
| 5387 | MCTP2 | -1.09 | $9.0×10^{-5}$ | -0.86 | 0.002 |
| 5388 | REV1 | -0.57 | $9.0×10^{-5}$ | -0.71 | $3.7×10^{-4}$ |
| 5389 | NCAM1 | -0.65 | $9.1×10^{-5}$ | -0.47 | $2.4×10^{-4}$ |
| 5390 | ENSG00000286996.1 | 1.28 | $9.1×10^{-5}$ | 1.30 | 0.005 |
| 5391 | RPP30 | -0.34 | $9.1×10^{-5}$ | -0.35 | $3.7×10^{-4}$ |
| 5392 | FOXO3B | 0.73 | $9.1×10^{-5}$ | 1.03 | $1.3×10^{-4}$ |
| 5393 | YTHDC1 | -0.83 | $9.1×10^{-5}$ | -0.47 | $1.1×10^{-4}$ |
| 5394 | LIFR-AS1 | 0.87 | $9.1×10^{-5}$ | 0.96 | 0.004 |
| 5395 | SNAPC5 | 0.43 | $9.1×10^{-5}$ | 0.50 | $5.5×10^{-4}$ |
| 5396 | DTX4 | -1.02 | $9.1×10^{-5}$ | -1.04 | $3.2×10^{-5}$ |
| 5397 | ENSG00000220702.1 | 2.28 | $9.2×10^{-5}$ | 3.56 | $4.4×10^{-5}$ |

| Rank | Gene identifier | Versus all log2FC | Versus all q value | Versus healthy log2FC | Versus healthy q value |
|---|---|---|---|---|---|
| 5398 | ENSG00000274272.1 | 1.17 | $9.2×10^{-5}$ | 1.52 | 0.002 |
| 5399 | CYP4F2 | 2.39 | $9.2×10^{-5}$ | 1.10 | 0.263 |
| 5400 | CD22 | 1.28 | $9.2×10^{-5}$ | 0.85 | $3.4×10^{-5}$ |
| 5401 | TUBG2 | 0.66 | $9.2×10^{-5}$ | 0.38 | 0.001 |
| 5402 | ENSG00000286760.2 | 1.11 | $9.2×10^{-5}$ | 0.87 | 0.009 |
| 5403 | ENSG00000289594.1 | 2.24 | $9.2×10^{-5}$ | 2.47 | 0.006 |
| 5404 | CLDN16 | 2.37 | $9.2×10^{-5}$ | 3.01 | $1.3×10^{-5}$ |
| 5405 | PSMD6 | -0.39 | $9.2×10^{-5}$ | -0.35 | $9.7×10^{-4}$ |
| 5406 | FGF13 | -1.55 | $9.3×10^{-5}$ | -1.01 | 0.022 |
| 5407 | SLC30A6 | -0.41 | $9.3×10^{-5}$ | -0.47 | $7.5×10^{-4}$ |
| 5408 | ENSG00000243389.1 | 1.91 | $9.3×10^{-5}$ | 2.23 | 0.003 |
| 5409 | ANKRD23 | 0.95 | $9.3×10^{-5}$ | 1.33 | 0.002 |
| 5410 | ENSG00000260563.3 | 0.85 | $9.3×10^{-5}$ | 1.08 | 0.004 |
| 5411 | PLEC | -0.94 | $9.3×10^{-5}$ | -1.40 | $1.6×10^{-7}$ |
| 5412 | ENSG00000279135.1 | 2.20 | $9.4×10^{-5}$ | 2.69 | 0.002 |
| 5413 | HPS6 | 0.68 | $9.5×10^{-5}$ | 0.40 | 0.002 |
| 5414 | OSBPL3 | -0.58 | $9.5×10^{-5}$ | -0.90 | $3.0×10^{-6}$ |
| 5415 | NAA60 | -0.42 | $9.5×10^{-5}$ | -0.26 | 0.006 |
| 5416 | CENPH | -0.51 | $9.5×10^{-5}$ | -0.52 | 0.001 |
| 5417 | STK4 | -0.55 | $9.5×10^{-5}$ | -0.44 | 0.001 |
| 5418 | ZNF233 | -1.33 | $9.5×10^{-5}$ | -1.78 | $1.8×10^{-4}$ |
| 5419 | GNE | 0.31 | $9.5×10^{-5}$ | 0.13 | 0.082 |
| 5420 | ENSG00000287787.1 | 1.28 | $9.5×10^{-5}$ | 0.77 | 0.095 |
| 5421 | STK26 | 0.61 | $9.5×10^{-5}$ | 0.69 | $9.0×10^{-5}$ |
| 5422 | SASH1 | -0.40 | $9.5×10^{-5}$ | -0.25 | 0.014 |
| 5423 | CBLL1-AS1 | 0.91 | $9.5×10^{-5}$ | 1.70 | $3.2×10^{-5}$ |
| 5424 | LRRC3-DT | 2.04 | $9.5×10^{-5}$ | 1.99 | 0.016 |
| 5425 | LURAP1L | -0.66 | $9.5×10^{-5}$ | -0.53 | 0.002 |
| 5426 | XRN1 | -1.62 | $9.6×10^{-5}$ | -0.98 | $1.7×10^{-4}$ |
| 5427 | INSIG1 | -1.01 | $9.6×10^{-5}$ | -1.48 | $1.5×10^{-6}$ |
| 5428 | FBXL22 | 2.11 | $9.6×10^{-5}$ | 1.50 | 0.022 |
| 5429 | TGM5 | 1.85 | $9.6×10^{-5}$ | 2.34 | 0.007 |
| 5430 | NUDT1 | 0.45 | $9.6×10^{-5}$ | 0.22 | 0.078 |
| 5431 | PLXNA1 | -0.48 | $9.6×10^{-5}$ | -0.64 | $1.8×10^{-7}$ |
| 5432 | SLC27A2 | 1.90 | $9.6×10^{-5}$ | 4.14 | $2.9×10^{-6}$ |
| 5433 | GLUD1 | -0.43 | $9.6×10^{-5}$ | -0.30 | $1.0×10^{-4}$ |
| 5434 | ENSG00000261114.1 | 1.45 | $9.7×10^{-5}$ | 2.72 | $2.1×10^{-4}$ |
| 5435 | ENSG00000287917.2 | -1.07 | $9.7×10^{-5}$ | -0.68 | 0.013 |
| 5436 | DDX41 | 0.58 | $9.7×10^{-5}$ | 0.46 | $1.3×10^{-4}$ |
| 5437 | SSBP2 | -1.14 | $9.7×10^{-5}$ | -1.65 | $7.8×10^{-6}$ |
| 5438 | ASB6 | 0.40 | $9.7×10^{-5}$ | 0.56 | $2.2×10^{-4}$ |
| 5439 | NCOA2 | -1.49 | $9.7×10^{-5}$ | -1.17 | $2.8×10^{-5}$ |
| 5440 | IGBP1 | -0.29 | $9.7×10^{-5}$ | -0.34 | 0.002 |
| 5441 | CCDC134 | 0.72 | $9.8×10^{-5}$ | 0.78 | $7.6×10^{-6}$ |
| 5442 | ENSG00000287712.1 | 1.85 | $9.8×10^{-5}$ | 2.99 | $3.8×10^{-5}$ |
| 5443 | PTGFR | -0.95 | $9.8×10^{-5}$ | -1.39 | $8.1×10^{-6}$ |
| 5444 | ACTR8 | -0.36 | $9.8×10^{-5}$ | -0.42 | 0.005 |
| 5445 | ZNF410 | -0.61 | $9.8×10^{-5}$ | -0.37 | $2.7×10^{-4}$ |
| 5446 | OAZ2 | 0.51 | $9.8×10^{-5}$ | 0.32 | $4.7×10^{-4}$ |
| 5447 | NOMO3 | 0.45 | $9.8×10^{-5}$ | 0.61 | $2.2×10^{-6}$ |

| Rank | Gene identifier | Versus all log2FC | Versus all q value | Versus healthy log2FC | Versus healthy q value |
|---|---|---|---|---|---|
| 5448 | PPP2R1B | -0.56 | $9.9×10^{-5}$ | -0.38 | 0.027 |
| 5449 | SNRPA1-DT | 1.61 | $9.9×10^{-5}$ | 1.82 | 0.011 |
| 5450 | RGS9 | 0.80 | $9.9×10^{-5}$ | 0.39 | 0.018 |
| 5451 | USP10 | -0.81 | $9.9×10^{-5}$ | -0.38 | $4.4×10^{-5}$ |
| 5452 | PTGFRN | 0.87 | $9.9×10^{-5}$ | 0.84 | 0.002 |
| 5453 | ENSG00000272468.1 | 1.41 | $1.0×10^{-4}$ | 1.91 | $2.9×10^{-4}$ |
| 5454 | SLF1 | -0.78 | $1.0×10^{-4}$ | -0.72 | $5.5×10^{-4}$ |
| 5455 | ENSG00000228436.4 | 0.51 | $1.0×10^{-4}$ | 0.23 | 0.162 |
| 5456 | IGFN1 | 2.08 | $1.0×10^{-4}$ | 2.07 | $4.9×10^{-4}$ |
| 5457 | CCDC77 | -0.73 | $1.0×10^{-4}$ | -0.53 | $7.8×10^{-4}$ |
| 5458 | ENSG00000230725.6 | 2.11 | $1.0×10^{-4}$ | 3.51 | $1.8×10^{-4}$ |
| 5459 | CPEB2 | -1.20 | $1.0×10^{-4}$ | -0.64 | $1.1×10^{-4}$ |
| 5460 | COLCA2 | 2.14 | $1.0×10^{-4}$ | 2.26 | 0.004 |
| 5461 | ENSG00000279520.1 | 1.14 | $1.0×10^{-4}$ | 1.81 | 0.011 |
| 5462 | ZNF699 | 0.52 | $1.0×10^{-4}$ | 0.56 | $7.6×10^{-4}$ |
| 5463 | RPS28 | 0.38 | $1.0×10^{-4}$ | 0.43 | 0.001 |
| 5464 | CIAPIN1 | 0.43 | $1.0×10^{-4}$ | 0.60 | $2.6×10^{-5}$ |
| 5465 | MYL10 | 2.22 | $1.0×10^{-4}$ | 2.97 | $9.2×10^{-4}$ |
| 5466 | ANO4 | -1.50 | $1.0×10^{-4}$ | -1.73 | $5.2×10^{-5}$ |
| 5467 | CNEP1R1 | 0.30 | $1.0×10^{-4}$ | 0.28 | 0.003 |
| 5468 | ENSG00000229109.2 | 2.03 | $1.0×10^{-4}$ | 2.10 | 0.006 |
| 5469 | CBFA2T2 | -0.55 | $1.0×10^{-4}$ | -0.42 | $4.1×10^{-4}$ |
| 5470 | PLEKHA3P1 | 2.36 | $1.0×10^{-4}$ | 2.83 | 0.004 |
| 5471 | HDHD5-AS1 | 1.94 | $1.0×10^{-4}$ | 1.91 | 0.01 |
| 5472 | GABPB1 | -0.94 | $1.0×10^{-4}$ | -0.58 | $4.1×10^{-4}$ |
| 5473 | SNHG28 | 1.50 | $1.0×10^{-4}$ | 1.03 | $3.8×10^{-5}$ |
| 5474 | DCAF11 | 0.46 | $1.0×10^{-4}$ | 0.16 | 0.023 |
| 5475 | MOV10L1 | 1.13 | $1.0×10^{-4}$ | 1.52 | 0.002 |
| 5476 | PRRC2B | -0.28 | $1.0×10^{-4}$ | -0.29 | 0.012 |
| 5477 | NIPSNAP3B | 1.45 | $1.0×10^{-4}$ | 0.45 | 0.082 |
| 5478 | ZNF92 | -0.87 | $1.0×10^{-4}$ | -0.49 | 0.001 |
| 5479 | RHOB | 1.39 | $1.0×10^{-4}$ | 2.47 | $1.6×10^{-8}$ |
| 5480 | THAP4 | -0.48 | $1.0×10^{-4}$ | -0.71 | $4.2×10^{-6}$ |
| 5481 | SLC9A8 | -0.95 | $1.1×10^{-4}$ | -0.38 | 0.007 |
| 5482 | ZNF137P | -0.97 | $1.1×10^{-4}$ | -0.68 | 0.05 |
| 5483 | MSH6 | -0.55 | $1.1×10^{-4}$ | -0.76 | $2.6×10^{-5}$ |
| 5484 | HSP90B3P | 1.86 | $1.1×10^{-4}$ | 2.99 | $5.9×10^{-4}$ |
| 5485 | SLC24A4 | 1.60 | $1.1×10^{-4}$ | 2.17 | 0.004 |
| 5486 | MRI1 | 0.51 | $1.1×10^{-4}$ | 0.36 | 0.001 |
| 5487 | ENSG00000203546.7 | 1.77 | $1.1×10^{-4}$ | 0.78 | 0.061 |
| 5488 | CHAF1A | -0.72 | $1.1×10^{-4}$ | -1.08 | $3.8×10^{-6}$ |
| 5489 | ANKRD42-DT | 0.73 | $1.1×10^{-4}$ | 1.11 | $1.8×10^{-4}$ |
| 5490 | SLC8A1 | -1.56 | $1.1×10^{-4}$ | -0.97 | $7.7×10^{-6}$ |
| 5491 | ZNF384 | -0.35 | $1.1×10^{-4}$ | -0.29 | 0.002 |
| 5492 | MT-CO2 | 0.75 | $1.1×10^{-4}$ | 0.65 | $9.1×10^{-4}$ |
| 5493 | ENSG00000288022.1 | 1.69 | $1.1×10^{-4}$ | 3.07 | $9.0×10^{-5}$ |
| 5494 | YAE1 | 0.43 | $1.1×10^{-4}$ | 0.60 | $7.8×10^{-5}$ |
| 5495 | PPP4R1-AS1 | 2.03 | $1.1×10^{-4}$ | 2.58 | 0.001 |
| 5496 | DHRS4L1 | 1.93 | $1.1×10^{-4}$ | 2.09 | 0.012 |
| 5497 | ZBTB37 | -0.53 | $1.1×10^{-4}$ | -0.41 | 0.065 |

| Rank | Gene identifier | Versus all log2FC | Versus all q value | Versus healthy log2FC | Versus healthy q value |
| --- | --- | --- | --- | --- | --- |
| 5498 | AMZ2P1 | 0.91 | $1.1×10^{-4}$ | 0.46 | 0.025 |
| 5499 | ENSG00000261136.1 | 1.62 | $1.1×10^{-4}$ | 2.19 | 0.01 |
| 5500 | TIGAR | 0.44 | $1.1×10^{-4}$ | 0.37 | 0.003 |
| 5501 | GNB4 | -0.95 | $1.1×10^{-4}$ | -0.69 | $1.2×10^{-5}$ |
| 5502 | ENSG00000288787.1 | 2.08 | $1.1×10^{-4}$ | 2.65 | $2.5×10^{-4}$ |
| 5503 | ITPKC | 0.41 | $1.1×10^{-4}$ | 0.36 | 0.005 |
| 5504 | ENSG00000275155.1 | 2.07 | $1.1×10^{-4}$ | 2.27 | 0.006 |
| 5505 | ENSG00000278899.1 | 1.70 | $1.1×10^{-4}$ | 1.59 | 0.011 |
| 5506 | KIF18A | -1.00 | $1.1×10^{-4}$ | -1.18 | $4.4×10^{-5}$ |
| 5507 | THOC5 | -0.38 | $1.1×10^{-4}$ | -0.50 | $7.5×10^{-5}$ |
| 5508 | WTAP | -1.38 | $1.1×10^{-4}$ | -0.67 | $4.2×10^{-6}$ |
| 5509 | ENSG00000270021.1 | 1.19 | $1.1×10^{-4}$ | 0.47 | 0.119 |
| 5510 | TMEM31 | 2.25 | $1.1×10^{-4}$ | 3.17 | $6.2×10^{-4}$ |
| 5511 | ENSG00000280399.1 | 1.20 | $1.1×10^{-4}$ | 1.77 | $1.8×10^{-4}$ |
| 5512 | ECT2 | -1.05 | $1.1×10^{-4}$ | -0.87 | $4.1×10^{-5}$ |
| 5513 | FAM193B-DT | 1.59 | $1.1×10^{-4}$ | 2.20 | 0.002 |
| 5514 | LINC00471 | 1.85 | $1.1×10^{-4}$ | 0.46 | 0.44 |
| 5515 | NIPBL-DT | 0.70 | $1.1×10^{-4}$ | 0.59 | $7.5×10^{-4}$ |
| 5516 | ENSG00000277831.1 | 1.96 | $1.1×10^{-4}$ | 2.81 | $2.1×10^{-4}$ |
| 5517 | BNC2 | -1.11 | $1.1×10^{-4}$ | -1.53 | $2.2×10^{-6}$ |
| 5518 | TSPOAP1-AS1 | 1.58 | $1.1×10^{-4}$ | 1.48 | 0.009 |
| 5519 | ENSG00000258122.1 | 2.03 | $1.1×10^{-4}$ | 0.79 | 0.255 |
| 5520 | OXSM | 0.52 | $1.1×10^{-4}$ | 0.46 | 0.003 |
| 5521 | RPS25 | 0.29 | $1.1×10^{-4}$ | 0.32 | 0.001 |
| 5522 | CPSF7 | -0.32 | $1.1×10^{-4}$ | -0.25 | 0.015 |
| 5523 | MPC1 | 0.74 | $1.1×10^{-4}$ | 0.20 | 0.071 |
| 5524 | MALT1-AS1 | 1.74 | $1.1×10^{-4}$ | 3.37 | $2.5×10^{-4}$ |
| 5525 | HAUS8 | -0.73 | $1.1×10^{-4}$ | -0.87 | 0.001 |
| 5526 | ENSG00000223475.1 | 1.92 | $1.1×10^{-4}$ | 1.95 | 0.024 |
| 5527 | FASTK | 0.64 | $1.1×10^{-4}$ | 0.23 | 0.062 |
| 5528 | KPNA1 | -0.34 | $1.2×10^{-4}$ | -0.25 | 0.005 |
| 5529 | LINC00847 | 0.92 | $1.2×10^{-4}$ | 0.67 | $5.0×10^{-5}$ |
| 5530 | RTF1 | -0.51 | $1.2×10^{-4}$ | -0.51 | $1.2×10^{-4}$ |
| 5531 | MLST8 | 0.60 | $1.2×10^{-4}$ | 0.13 | 0.148 |
| 5532 | SMARCD1 | -0.44 | $1.2×10^{-4}$ | -0.26 | 0.001 |
| 5533 | ENSG00000196656.7 | 0.62 | $1.2×10^{-4}$ | 0.74 | $5.2×10^{-4}$ |
| 5534 | ZNF382 | -1.42 | $1.2×10^{-4}$ | -1.17 | $2.9×10^{-5}$ |
| 5535 | ZNF461 | -0.68 | $1.2×10^{-4}$ | -0.43 | 0.003 |
| 5536 | ENSG00000228477.1 | 2.03 | $1.2×10^{-4}$ | 3.25 | $1.2×10^{-4}$ |
| 5537 | CHST2 | 1.37 | $1.2×10^{-4}$ | 1.74 | $1.1×10^{-6}$ |
| 5538 | ENSG00000272008.1 | 2.28 | $1.2×10^{-4}$ | 2.82 | 0.004 |
| 5539 | PSMF1 | -0.82 | $1.2×10^{-4}$ | -0.41 | $2.4×10^{-6}$ |
| 5540 | ENSG00000278737.1 | 1.62 | $1.2×10^{-4}$ | 2.13 | 0.002 |
| 5541 | ENSG00000236662.1 | 2.22 | $1.2×10^{-4}$ | 3.06 | $4.7×10^{-4}$ |
| 5542 | DUT | 0.41 | $1.2×10^{-4}$ | 0.18 | 0.015 |
| 5543 | NR3C2 | -0.94 | $1.2×10^{-4}$ | -0.74 | 0.017 |
| 5544 | TNFRSF25 | 0.88 | $1.2×10^{-4}$ | 1.04 | $4.7×10^{-6}$ |
| 5545 | BOD1L1 | -0.47 | $1.2×10^{-4}$ | -0.21 | 0.057 |
| 5546 | RALA | -0.76 | $1.2×10^{-4}$ | -0.56 | $2.5×10^{-5}$ |
| 5547 | ANKRD52 | -0.65 | $1.2×10^{-4}$ | -0.53 | $5.1×10^{-4}$ |

| Rank | Gene identifier | Versus all log2FC | Versus all q value | Versus healthy log2FC | Versus healthy q value |
|---|---|---|---|---|---|
| 5548 | AURKAIP1 | 0.46 | $1.2×10^{-4}$ | 0.23 | 0.118 |
| 5549 | STX18 | -0.60 | $1.2×10^{-4}$ | -0.31 | 0.002 |
| 5550 | NPTX2 | 1.33 | $1.2×10^{-4}$ | 1.18 | 0.051 |
| 5551 | LAMTOR5-AS1 | 0.84 | $1.2×10^{-4}$ | 0.95 | 0.02 |
| 5552 | YTHDF1 | 0.33 | $1.2×10^{-4}$ | 0.42 | 0.002 |
| 5553 | PLPP4 | 1.47 | $1.2×10^{-4}$ | 1.62 | $2.6×10^{-4}$ |
| 5554 | DHODH | 0.68 | $1.2×10^{-4}$ | 0.67 | 0.001 |
| 5555 | ZNF790-AS1 | 0.67 | $1.2×10^{-4}$ | 0.94 | $2.6×10^{-4}$ |
| 5556 | ENSG00000275401.1 | 2.15 | $1.2×10^{-4}$ | 2.59 | 0.01 |
| 5557 | ENSG00000287168.2 | -1.00 | $1.2×10^{-4}$ | -1.08 | 0.002 |
| 5558 | XRCC5 | -0.35 | $1.2×10^{-4}$ | -0.56 | $3.6×10^{-6}$ |
| 5559 | H2BP1 | 1.42 | $1.2×10^{-4}$ | 2.74 | $1.2×10^{-6}$ |
| 5560 | ZNF221 | -1.14 | $1.2×10^{-4}$ | -1.12 | 0.004 |
| 5561 | DHFR2 | 0.77 | $1.2×10^{-4}$ | 0.38 | 0.014 |
| 5562 | LINC01135 | -1.30 | $1.2×10^{-4}$ | -1.46 | 0.006 |
| 5563 | FNDC3A | -1.29 | $1.2×10^{-4}$ | -0.38 | 0.023 |
| 5564 | DYDC2 | 2.06 | $1.2×10^{-4}$ | 1.48 | 0.115 |
| 5565 | ENSG00000272843.1 | 2.00 | $1.2×10^{-4}$ | 2.25 | $8.9×10^{-4}$ |
| 5566 | RWDD2A | 0.43 | $1.2×10^{-4}$ | 0.69 | $4.2×10^{-6}$ |
| 5567 | ENSG00000235530.7 | 1.63 | $1.2×10^{-4}$ | 1.64 | 0.018 |
| 5568 | GNB1 | -0.21 | $1.2×10^{-4}$ | -0.24 | $4.0×10^{-4}$ |
| 5569 | ENSG00000288103.1 | 2.38 | $1.2×10^{-4}$ | 2.71 | 0.015 |
| 5570 | PCYT1B | 2.01 | $1.2×10^{-4}$ | 2.76 | $1.0×10^{-4}$ |
| 5571 | DUSP23 | 0.63 | $1.2×10^{-4}$ | 0.75 | $5.1×10^{-4}$ |
| 5572 | ENSG00000270937.1 | 2.15 | $1.2×10^{-4}$ | 2.48 | $8.1×10^{-4}$ |
| 5573 | INPP5F | 0.61 | $1.2×10^{-4}$ | 0.26 | 0.017 |
| 5574 | GGTA1 | 2.27 | $1.2×10^{-4}$ | 1.65 | 0.087 |
| 5575 | UBR3 | -0.73 | $1.2×10^{-4}$ | -1.12 | $6.6×10^{-5}$ |
| 5576 | ZBTB6 | 0.30 | $1.2×10^{-4}$ | 0.24 | 0.036 |
| 5577 | IRF2 | -1.60 | $1.2×10^{-4}$ | -0.78 | $4.6×10^{-5}$ |
| 5578 | HMMR | -0.75 | $1.2×10^{-4}$ | -1.00 | $2.9×10^{-7}$ |
| 5579 | ENSG00000279140.1 | 1.23 | $1.2×10^{-4}$ | 1.45 | 0.002 |
| 5580 | MAP4K3-DT | -0.62 | $1.3×10^{-4}$ | -0.41 | $3.3×10^{-4}$ |
| 5581 | ENSG00000268193.5 | 2.09 | $1.3×10^{-4}$ | 2.79 | 0.016 |
| 5582 | SH2D6 | 1.43 | $1.3×10^{-4}$ | 0.69 | 0.059 |
| 5583 | ADH5 | -0.57 | $1.3×10^{-4}$ | -0.84 | $2.6×10^{-5}$ |
| 5584 | YOD1 | 1.27 | $1.3×10^{-4}$ | 1.84 | $7.0×10^{-8}$ |
| 5585 | EPHB1 | -1.18 | $1.3×10^{-4}$ | -0.65 | 0.002 |
| 5586 | ENSG00000260634.1 | 2.05 | $1.3×10^{-4}$ | 2.25 | 0.004 |
| 5587 | FAM118B | -0.37 | $1.3×10^{-4}$ | -0.39 | 0.011 |
| 5588 | ZNF275 | 0.67 | $1.3×10^{-4}$ | 0.83 | $1.5×10^{-6}$ |
| 5589 | NDUFA11 | 0.37 | $1.3×10^{-4}$ | 0.32 | 0.008 |
| 5590 | TMEM35A | 1.36 | $1.3×10^{-4}$ | 0.35 | 0.044 |
| 5591 | DELE1 | -0.36 | $1.3×10^{-4}$ | -0.43 | $4.8×10^{-4}$ |
| 5592 | TSTD3 | -0.67 | $1.3×10^{-4}$ | -0.89 | $1.8×10^{-4}$ |
| 5593 | KCNS3 | -1.11 | $1.3×10^{-4}$ | -0.97 | $1.5×10^{-6}$ |
| 5594 | TICAM2 | -1.05 | $1.3×10^{-4}$ | -1.33 | $6.8×10^{-5}$ |
| 5595 | ENSG00000219992.2 | 1.39 | $1.3×10^{-4}$ | 1.43 | 0.025 |
| 5596 | THBD | 1.80 | $1.3×10^{-4}$ | 2.68 | $4.6×10^{-6}$ |
| 5597 | ENSG00000268400.5 | 2.95 | $1.3×10^{-4}$ | 3.25 | 0.008 |

| Rank | Gene identifier | Versus all log2FC | Versus all q value | Versus healthy log2FC | Versus healthy q value |
| --- | --- | --- | --- | --- | --- |
| 5598 | ENSG00000261159.1 | 1.87 | $1.3×10^{-4}$ | 2.33 | 0.008 |
| 5599 | FGGY-DT | 0.77 | $1.3×10^{-4}$ | 0.59 | 0.069 |
| 5600 | PRKCI | -0.45 | $1.3×10^{-4}$ | -0.47 | 0.003 |
| 5601 | C9ORF152 | 2.10 | $1.3×10^{-4}$ | 2.80 | 0.006 |
| 5602 | FAM32A | 0.44 | $1.3×10^{-4}$ | 0.60 | $5.2×10^{-5}$ |
| 5603 | ENSG00000233242.3 | 2.24 | $1.3×10^{-4}$ | 2.40 | 0.01 |
| 5604 | RFTN1 | -0.90 | $1.3×10^{-4}$ | -0.85 | $1.3×10^{-4}$ |
| 5605 | BTN2A1 | 0.90 | $1.3×10^{-4}$ | 1.44 | $3.3×10^{-7}$ |
| 5606 | ENSG00000260170.1 | 2.64 | $1.3×10^{-4}$ | 2.85 | 0.025 |
| 5607 | BLACAT1 | 1.98 | $1.3×10^{-4}$ | 1.90 | 0.063 |
| 5608 | CCDC82 | -0.59 | $1.3×10^{-4}$ | -0.31 | 0.026 |
| 5609 | TMEM190 | 2.64 | $1.3×10^{-4}$ | 3.98 | $9.3×10^{-6}$ |
| 5610 | SERF2 | 0.45 | $1.3×10^{-4}$ | 0.38 | $7.2×10^{-4}$ |
| 5611 | ENSG00000257086.1 | 1.11 | $1.3×10^{-4}$ | 0.90 | 0.007 |
| 5612 | KIZ | -1.12 | $1.3×10^{-4}$ | -0.80 | 0.004 |
| 5613 | ENSG00000227959.2 | 1.93 | $1.3×10^{-4}$ | 2.28 | 0.008 |
| 5614 | FAHD2B | 1.31 | $1.3×10^{-4}$ | 0.51 | 0.041 |
| 5615 | ZXDC | 0.38 | $1.3×10^{-4}$ | 0.37 | $1.3×10^{-4}$ |
| 5616 | PADI4 | 2.04 | $1.3×10^{-4}$ | 1.86 | 0.088 |
| 5617 | ENSG00000273175.1 | 2.09 | $1.3×10^{-4}$ | 3.14 | $5.0×10^{-4}$ |
| 5618 | ENSG00000285106.2 | -1.18 | $1.3×10^{-4}$ | -0.64 | 0.005 |
| 5619 | APEH | 0.53 | $1.3×10^{-4}$ | 0.16 | 0.06 |
| 5620 | PCNX3 | -0.40 | $1.3×10^{-4}$ | -0.31 | $3.7×10^{-5}$ |
| 5621 | DPP8 | -0.36 | $1.3×10^{-4}$ | -0.39 | 0.002 |
| 5622 | CLDND2 | 1.29 | $1.3×10^{-4}$ | 1.32 | 0.005 |
| 5623 | APLF | -0.52 | $1.3×10^{-4}$ | -0.33 | 0.103 |
| 5624 | YBX1 | 0.66 | $1.3×10^{-4}$ | 0.35 | $3.6×10^{-4}$ |
| 5625 | PRPF3 | -1.08 | $1.4×10^{-4}$ | -0.50 | $2.9×10^{-4}$ |
| 5626 | ABHD4 | 0.58 | $1.4×10^{-4}$ | 0.38 | $7.5×10^{-4}$ |
| 5627 | SAG | 2.12 | $1.4×10^{-4}$ | 2.28 | 0.011 |
| 5628 | ENSG00000262227.1 | 1.23 | $1.4×10^{-4}$ | 1.20 | 0.005 |
| 5629 | ENSG00000289312.1 | 1.86 | $1.4×10^{-4}$ | 2.05 | 0.011 |
| 5630 | RP1L1 | -2.12 | $1.4×10^{-4}$ | -0.65 | 0.481 |
| 5631 | ZNF516 | -0.48 | $1.4×10^{-4}$ | -0.37 | 0.005 |
| 5632 | ENSG00000255959.1 | 1.57 | $1.4×10^{-4}$ | 1.87 | 0.031 |
| 5633 | SUV39H2-DT | 0.79 | $1.4×10^{-4}$ | 0.78 | 0.033 |
| 5634 | UBIAD1 | 0.73 | $1.4×10^{-4}$ | 0.85 | $5.2×10^{-5}$ |
| 5635 | LSM4 | 0.42 | $1.4×10^{-4}$ | 0.13 | 0.19 |
| 5636 | IKBKE | -1.63 | $1.4×10^{-4}$ | -1.33 | $3.1×10^{-6}$ |
| 5637 | LINC02612 | 2.37 | $1.4×10^{-4}$ | 3.71 | $3.5×10^{-5}$ |
| 5638 | TPM3 | -0.54 | $1.4×10^{-4}$ | -0.33 | $1.2×10^{-4}$ |
| 5639 | ENSG00000250222.3 | 1.04 | $1.4×10^{-4}$ | 0.55 | 0.051 |
| 5640 | GTF2E2 | -0.45 | $1.4×10^{-4}$ | -0.37 | $3.2×10^{-4}$ |
| 5641 | INPP4B | -0.99 | $1.4×10^{-4}$ | -0.95 | $1.1×10^{-4}$ |
| 5642 | LINC01962 | 1.99 | $1.4×10^{-4}$ | 2.59 | 0.004 |
| 5643 | WDR26 | -0.67 | $1.4×10^{-4}$ | -0.75 | $2.9×10^{-4}$ |
| 5644 | GRB10 | -1.16 | $1.4×10^{-4}$ | -0.60 | $3.8×10^{-4}$ |
| 5645 | BLVRB | 0.80 | $1.4×10^{-4}$ | 0.36 | 0.001 |
| 5646 | RBM41 | -0.80 | $1.4×10^{-4}$ | -0.81 | $2.2×10^{-4}$ |
| 5647 | ZNF189 | -0.47 | $1.4×10^{-4}$ | -0.34 | 0.016 |

| Rank | Gene identifier | Versus all log2FC | Versus all q value | Versus healthy log2FC | Versus healthy q value |
|---|---|---|---|---|---|
| 5648 | ENSG00000270482.1 | 1.72 | $1.4×10^{-4}$ | 2.42 | 0.001 |
| 5649 | RAP2C-AS1 | -0.88 | $1.4×10^{-4}$ | -1.11 | $9.3×10^{-4}$ |
| 5650 | PRDM12 | 1.83 | $1.4×10^{-4}$ | 1.67 | 0.005 |
| 5651 | APMAP | 0.59 | $1.4×10^{-4}$ | 0.27 | $1.5×10^{-4}$ |
| 5652 | GUK1 | 0.34 | $1.4×10^{-4}$ | 0.31 | 0.007 |
| 5653 | MAT1A | 1.97 | $1.4×10^{-4}$ | 2.19 | 0.003 |
| 5654 | OR2S2 | 2.06 | $1.4×10^{-4}$ | 3.53 | $1.4×10^{-6}$ |
| 5655 | SUB1P1 | 1.74 | $1.4×10^{-4}$ | 1.40 | 0.059 |
| 5656 | CSF1 | -0.72 | $1.4×10^{-4}$ | -0.43 | $3.5×10^{-6}$ |
| 5657 | TBX4 | 1.45 | $1.4×10^{-4}$ | 1.48 | 0.002 |
| 5658 | ENSG00000226679.1 | 2.13 | $1.4×10^{-4}$ | 3.28 | $1.3×10^{-5}$ |
| 5659 | ENSG00000279953.1 | 1.85 | $1.4×10^{-4}$ | 2.59 | 0.001 |
| 5660 | MTCO1P12 | 0.57 | $1.4×10^{-4}$ | 0.36 | 0.087 |
| 5661 | ENSG00000226241.2 | 1.82 | $1.4×10^{-4}$ | 2.69 | $1.1×10^{-4}$ |
| 5662 | RIMBP2 | -2.30 | $1.4×10^{-4}$ | -0.90 | 0.212 |
| 5663 | IDUA | 0.38 | $1.4×10^{-4}$ | 0.40 | $4.5×10^{-4}$ |
| 5664 | MYCBP | -0.53 | $1.4×10^{-4}$ | -0.56 | $6.9×10^{-4}$ |
| 5665 | USP15 | -1.11 | $1.4×10^{-4}$ | -0.63 | $5.6×10^{-5}$ |
| 5666 | RBPMS2 | 0.94 | $1.4×10^{-4}$ | 0.92 | $6.8×10^{-4}$ |
| 5667 | GREB1L | -1.20 | $1.4×10^{-4}$ | -1.60 | $5.6×10^{-6}$ |
| 5668 | ENSG00000265408.1 | 2.07 | $1.4×10^{-4}$ | 2.53 | 0.004 |
| 5669 | LETM2 | 0.74 | $1.4×10^{-4}$ | 0.52 | 0.023 |
| 5670 | TNFRSF12A | 1.40 | $1.4×10^{-4}$ | 1.88 | $3.4×10^{-6}$ |
| 5671 | MIA-RAB4B | 2.74 | $1.5×10^{-4}$ | 2.55 | 0.068 |
| 5672 | OGDHL | 2.12 | $1.5×10^{-4}$ | 2.05 | 0.007 |
| 5673 | ADAMTS12 | -0.81 | $1.5×10^{-4}$ | -1.00 | 0.002 |
| 5674 | BOLA3-AS1 | 1.19 | $1.5×10^{-4}$ | 0.24 | 0.106 |
| 5675 | DNAJB6P2 | 1.55 | $1.5×10^{-4}$ | 1.79 | 0.044 |
| 5676 | PGAP3 | 0.77 | $1.5×10^{-4}$ | 0.50 | $1.5×10^{-4}$ |
| 5677 | PSORS1C1 | 1.10 | $1.5×10^{-4}$ | 1.59 | $8.6×10^{-7}$ |
| 5678 | DDX52 | -0.71 | $1.5×10^{-4}$ | -0.26 | 0.032 |
| 5679 | FZD5 | 0.73 | $1.5×10^{-4}$ | 1.25 | $7.6×10^{-7}$ |
| 5680 | INTS5 | 0.28 | $1.5×10^{-4}$ | 0.27 | 0.004 |
| 5681 | JAZF1 | -1.40 | $1.5×10^{-4}$ | -1.42 | $4.9×10^{-6}$ |
| 5682 | METTL14-DT | 1.71 | $1.5×10^{-4}$ | 3.14 | $3.6×10^{-5}$ |
| 5683 | EXOC3-AS1 | 0.63 | $1.5×10^{-4}$ | 0.34 | 0.073 |
| 5684 | ENSG00000259868.3 | -2.13 | $1.5×10^{-4}$ | -1.85 | 0.012 |
| 5685 | SLC13A2 | 2.18 | $1.5×10^{-4}$ | 3.20 | 0.002 |
| 5686 | PCBP3 | -0.72 | $1.5×10^{-4}$ | -0.94 | $7.8×10^{-5}$ |
| 5687 | PMS2P3 | -0.60 | $1.5×10^{-4}$ | -0.22 | 0.306 |
| 5688 | TTC31 | -0.60 | $1.5×10^{-4}$ | -0.68 | $2.8×10^{-4}$ |
| 5689 | SLC35A2 | 0.45 | $1.5×10^{-4}$ | 0.63 | $2.0×10^{-4}$ |
| 5690 | CLSPN | -0.85 | $1.5×10^{-4}$ | -1.19 | $4.8×10^{-5}$ |
| 5691 | RPS27 | 0.29 | $1.5×10^{-4}$ | 0.46 | $2.1×10^{-4}$ |
| 5692 | ZNF654 | -0.56 | $1.5×10^{-4}$ | -0.31 | 0.029 |
| 5693 | ZNF770 | 0.48 | $1.5×10^{-4}$ | 0.59 | $7.3×10^{-6}$ |
| 5694 | RFXAP | -0.56 | $1.5×10^{-4}$ | -0.51 | 0.014 |
| 5695 | ENSG00000228040.1 | 1.66 | $1.5×10^{-4}$ | 1.74 | 0.07 |
| 5696 | ENSG00000203392.3 | -1.80 | $1.5×10^{-4}$ | -1.23 | 0.087 |
| 5697 | BAHCC1 | -0.82 | $1.5×10^{-4}$ | -0.59 | $5.5×10^{-5}$ |

| Rank | Gene identifier | Versus all log2FC | Versus all q value | Versus healthy log2FC | Versus healthy q value |
| --- | --- | --- | --- | --- | --- |
| 5698 | ENSG00000279792.1 | 1.62 | $1.5×10^{-4}$ | 2.27 | 0.005 |
| 5699 | ENSG00000272142.4 | 0.67 | $1.5×10^{-4}$ | 0.28 | 0.04 |
| 5700 | ENSG00000263620.1 | 0.66 | $1.5×10^{-4}$ | 0.88 | 0.003 |
| 5701 | KLHL35 | 1.05 | $1.5×10^{-4}$ | 0.56 | 0.09 |
| 5702 | MMGT1 | 0.52 | $1.5×10^{-4}$ | 0.27 | 0.007 |
| 5703 | RALGPS1 | -0.65 | $1.5×10^{-4}$ | -0.91 | $4.2×10^{-5}$ |
| 5704 | ENSG00000224409.1 | 1.93 | $1.5×10^{-4}$ | 1.57 | 0.015 |
| 5705 | SLC4A1AP | -0.36 | $1.5×10^{-4}$ | -0.27 | 0.007 |
| 5706 | CSAD | 0.59 | $1.5×10^{-4}$ | 0.55 | $6.7×10^{-5}$ |
| 5707 | PLA2G12A | 1.03 | $1.5×10^{-4}$ | 0.24 | 0.026 |
| 5708 | ZC3H11B | -1.60 | $1.5×10^{-4}$ | -1.60 | 0.013 |
| 5709 | AASS | -0.54 | $1.5×10^{-4}$ | -0.40 | 0.012 |
| 5710 | ZNF280B | 1.33 | $1.5×10^{-4}$ | 0.96 | 0.035 |
| 5711 | BCOR | -0.67 | $1.5×10^{-4}$ | -0.51 | $6.9×10^{-4}$ |
| 5712 | NFIC | -0.72 | $1.5×10^{-4}$ | -1.03 | $8.4×10^{-7}$ |
| 5713 | MTF2 | -1.24 | $1.6×10^{-4}$ | -0.70 | $9.4×10^{-5}$ |
| 5714 | GUSBP1 | -0.55 | $1.6×10^{-4}$ | -0.43 | 0.031 |
| 5715 | C14ORF119 | 0.27 | $1.6×10^{-4}$ | 0.32 | $6.8×10^{-4}$ |
| 5716 | MT-ND4 | 0.77 | $1.6×10^{-4}$ | 0.65 | $7.5×10^{-4}$ |
| 5717 | MISP3 | 1.55 | $1.6×10^{-4}$ | 0.72 | 0.045 |
| 5718 | NPTN | -0.47 | $1.6×10^{-4}$ | -0.26 | $2.4×10^{-4}$ |
| 5719 | ZNF286A-TBC1D26 | 2.50 | $1.6×10^{-4}$ | 1.39 | 0.233 |
| 5720 | LINC02798 | 1.51 | $1.6×10^{-4}$ | 1.58 | 0.003 |
| 5721 | TMEM230 | 0.41 | $1.6×10^{-4}$ | 0.15 | 0.04 |
| 5722 | RNFT1-DT | 2.15 | $1.6×10^{-4}$ | 2.58 | $2.6×10^{-4}$ |
| 5723 | C5ORF63 | 0.79 | $1.6×10^{-4}$ | 0.72 | 0.016 |
| 5724 | TBL2 | -0.37 | $1.6×10^{-4}$ | -0.30 | $9.9×10^{-4}$ |
| 5725 | MT-CO3 | 0.75 | $1.6×10^{-4}$ | 0.61 | $1.4×10^{-4}$ |
| 5726 | THAP12 | 0.53 | $1.6×10^{-4}$ | 0.12 | 0.207 |
| 5727 | ENSG00000251532.1 | 1.45 | $1.6×10^{-4}$ | 1.85 | 0.002 |
| 5728 | LYST | -0.70 | $1.6×10^{-4}$ | -0.98 | $9.5×10^{-4}$ |
| 5729 | ENSG00000274227.1 | 1.84 | $1.6×10^{-4}$ | 2.00 | 0.008 |
| 5730 | ENSG00000285996.1 | 1.51 | $1.6×10^{-4}$ | 1.29 | 0.03 |
| 5731 | RTF2 | 0.33 | $1.6×10^{-4}$ | 0.23 | 0.004 |
| 5732 | ENSG00000236064.3 | 2.30 | $1.6×10^{-4}$ | 3.58 | $7.0×10^{-6}$ |
| 5733 | PCBD2 | 0.55 | $1.6×10^{-4}$ | 0.32 | 0.01 |
| 5734 | LOH12CR2 | 1.75 | $1.6×10^{-4}$ | 0.42 | 0.216 |
| 5735 | SYNPO2 | 0.82 | $1.6×10^{-4}$ | 1.09 | $3.1×10^{-4}$ |
| 5736 | EIPR1 | -0.42 | $1.6×10^{-4}$ | -0.67 | $2.5×10^{-6}$ |
| 5737 | HBZ | 1.95 | $1.6×10^{-4}$ | 2.10 | 0.021 |
| 5738 | RBM38-AS1 | 2.06 | $1.6×10^{-4}$ | 2.22 | 0.008 |
| 5739 | CWC22 | -0.87 | $1.6×10^{-4}$ | -0.63 | $1.6×10^{-5}$ |
| 5740 | ENSG00000258881.6 | 1.94 | $1.6×10^{-4}$ | 1.01 | 0.129 |
| 5741 | ENSG00000227992.1 | -1.36 | $1.6×10^{-4}$ | -1.12 | 0.042 |
| 5742 | LAMB4 | 1.53 | $1.6×10^{-4}$ | 1.10 | 0.047 |
| 5743 | TFE3 | -0.40 | $1.6×10^{-4}$ | -0.38 | $8.6×10^{-6}$ |
| 5744 | PIK3CB | -0.61 | $1.6×10^{-4}$ | -0.98 | $4.5×10^{-5}$ |
| 5745 | PANK2 | -0.48 | $1.6×10^{-4}$ | -0.17 | 0.028 |
| 5746 | ENSG00000256802.3 | 1.32 | $1.6×10^{-4}$ | 1.75 | $5.5×10^{-5}$ |
| 5747 | HIC1 | 0.49 | $1.6×10^{-4}$ | 0.33 | 0.007 |

| Rank | Gene identifier | Versus all log2FC | Versus all q value | Versus healthy log2FC | Versus healthy q value |
| --- | --- | --- | --- | --- | --- |
| 5748 | CTNNA1 | -0.62 | $1.6×10^{-4}$ | -0.35 | $3.5×10^{-6}$ |
| 5749 | GPR45 | 1.84 | $1.6×10^{-4}$ | 2.38 | 0.003 |
| 5750 | ENSG00000272247.1 | 2.18 | $1.7×10^{-4}$ | 2.45 | $5.5×10^{-4}$ |
| 5751 | RAB27B | 1.35 | $1.7×10^{-4}$ | 2.19 | $1.6×10^{-8}$ |
| 5752 | ENSG00000273599.1 | 2.02 | $1.7×10^{-4}$ | 3.55 | 0.005 |
| 5753 | SGSH | -0.76 | $1.7×10^{-4}$ | -0.45 | $3.4×10^{-5}$ |
| 5754 | CFAP46 | 1.06 | $1.7×10^{-4}$ | 0.92 | 0.004 |
| 5755 | RPL23AP53 | 1.07 | $1.7×10^{-4}$ | 1.08 | $1.1×10^{-4}$ |
| 5756 | RNASEK-C17ORF49 | 0.94 | $1.7×10^{-4}$ | 1.58 | 0.003 |
| 5757 | RP1 | 2.26 | $1.7×10^{-4}$ | 3.44 | $4.3×10^{-6}$ |
| 5758 | PRNP | 0.56 | $1.7×10^{-4}$ | 0.81 | $9.3×10^{-6}$ |
| 5759 | CCDC93 | -0.53 | $1.7×10^{-4}$ | -0.42 | 0.004 |
| 5760 | RAP1GDS1 | -0.45 | $1.7×10^{-4}$ | -0.71 | $1.3×10^{-5}$ |
| 5761 | ZNF33A | -0.94 | $1.7×10^{-4}$ | -1.03 | $8.0×10^{-5}$ |
| 5762 | SNUPN | -0.62 | $1.7×10^{-4}$ | -0.72 | $8.6×10^{-5}$ |
| 5763 | STT3A | 0.28 | $1.7×10^{-4}$ | 0.19 | 0.003 |
| 5764 | PRKXP1 | 1.42 | $1.7×10^{-4}$ | 1.76 | 0.012 |
| 5765 | REEP2 | 1.30 | $1.7×10^{-4}$ | 0.55 | $7.5×10^{-4}$ |
| 5766 | ENSG00000226992.1 | 0.56 | $1.7×10^{-4}$ | 0.55 | 0.003 |
| 5767 | ENSG00000274322.1 | 1.97 | $1.7×10^{-4}$ | 3.00 | $6.7×10^{-4}$ |
| 5768 | MIF4GD | 0.92 | $1.7×10^{-4}$ | 0.17 | 0.319 |
| 5769 | ZNF521 | -1.16 | $1.7×10^{-4}$ | -1.64 | $4.3×10^{-5}$ |
| 5770 | ZGRF1 | -0.87 | $1.7×10^{-4}$ | -1.39 | $2.8×10^{-5}$ |
| 5771 | USP4 | -0.37 | $1.7×10^{-4}$ | -0.51 | $1.8×10^{-5}$ |
| 5772 | ENSG00000232774.8 | 1.33 | $1.7×10^{-4}$ | 1.93 | $6.1×10^{-4}$ |
| 5773 | ZNF282 | -0.51 | $1.7×10^{-4}$ | -0.27 | 0.012 |
| 5774 | LINC00863 | 0.47 | $1.7×10^{-4}$ | 0.61 | $1.4×10^{-4}$ |
| 5775 | OBI1 | -0.69 | $1.7×10^{-4}$ | -0.36 | 0.008 |
| 5776 | NAA38 | 0.45 | $1.7×10^{-4}$ | 0.29 | 0.054 |
| 5777 | SLC17A9 | 0.56 | $1.7×10^{-4}$ | 0.50 | 0.018 |
| 5778 | PEF1 | 0.50 | $1.7×10^{-4}$ | 0.64 | $6.1×10^{-5}$ |
| 5779 | SLC41A1 | 0.50 | $1.7×10^{-4}$ | 0.76 | $4.3×10^{-7}$ |
| 5780 | ANKRD54 | 0.34 | $1.7×10^{-4}$ | 0.19 | 0.096 |
| 5781 | ENSG00000188002.11 | 0.31 | $1.7×10^{-4}$ | 0.21 | 0.168 |
| 5782 | ENSG00000279164.1 | 2.64 | $1.7×10^{-4}$ | 3.47 | $1.7×10^{-4}$ |
| 5783 | THEM6 | 1.07 | $1.7×10^{-4}$ | 0.21 | 0.104 |
| 5784 | ZNF219 | 0.66 | $1.7×10^{-4}$ | 0.24 | 0.025 |
| 5785 | CD7 | 1.56 | $1.7×10^{-4}$ | 2.62 | $2.1×10^{-7}$ |
| 5786 | NDUFS5 | 0.52 | $1.7×10^{-4}$ | 0.35 | 0.002 |
| 5787 | ERCC4 | -0.36 | $1.7×10^{-4}$ | -0.26 | 0.09 |
| 5788 | COPG1 | -0.49 | $1.7×10^{-4}$ | -0.63 | $1.3×10^{-7}$ |
| 5789 | ZFP36L2 | -1.26 | $1.7×10^{-4}$ | -1.00 | $3.6×10^{-8}$ |
| 5790 | NALT1 | 1.65 | $1.7×10^{-4}$ | 2.09 | 0.006 |
| 5791 | ENSG00000286381.1 | 1.30 | $1.7×10^{-4}$ | 0.75 | 0.051 |
| 5792 | ENSG00000281333.2 | 1.80 | $1.7×10^{-4}$ | 1.53 | 0.009 |
| 5793 | MT-CO1 | 0.58 | $1.7×10^{-4}$ | 0.51 | 0.001 |
| 5794 | NTMT1 | 0.69 | $1.7×10^{-4}$ | 0.72 | $6.8×10^{-5}$ |
| 5795 | ENSG00000287252.2 | 2.13 | $1.8×10^{-4}$ | 3.09 | $3.6×10^{-5}$ |
| 5796 | ENSG00000250244.5 | 1.44 | $1.8×10^{-4}$ | 1.70 | 0.04 |
| 5797 | CEP85 | 0.80 | $1.8×10^{-4}$ | 0.38 | 0.002 |

| Rank | Gene identifier | Versus all log2FC | Versus all q value | Versus healthy log2FC | Versus healthy q value |
| --- | --- | --- | --- | --- | --- |
| 5798 | RHOF | 1.01 | $1.8×10^{-4}$ | 0.86 | $2.0×10^{-5}$ |
| 5799 | LINC00824 | 1.96 | $1.8×10^{-4}$ | 3.10 | $1.3×10^{-5}$ |
| 5800 | BMP7 | 1.85 | $1.8×10^{-4}$ | 2.14 | 0.005 |
| 5801 | ENSG00000234936.1 | 1.83 | $1.8×10^{-4}$ | 2.88 | $7.3×10^{-5}$ |
| 5802 | COLGALT2 | 0.67 | $1.8×10^{-4}$ | 0.46 | 0.004 |
| 5803 | PPP2R1A | -0.35 | $1.8×10^{-4}$ | -0.51 | $7.2×10^{-7}$ |
| 5804 | TMEM51-AS1 | -1.88 | $1.8×10^{-4}$ | -1.41 | 0.098 |
| 5805 | HIVEP1 | -1.26 | $1.8×10^{-4}$ | -0.51 | 0.019 |
| 5806 | REXO4 | -0.54 | $1.8×10^{-4}$ | -0.28 | 0.013 |
| 5807 | INVS | -0.94 | $1.8×10^{-4}$ | -1.31 | $1.7×10^{-5}$ |
| 5808 | ISYNA1 | 0.93 | $1.8×10^{-4}$ | 0.99 | $6.5×10^{-5}$ |
| 5809 | TMEM107 | 0.89 | $1.8×10^{-4}$ | 0.26 | 0.048 |
| 5810 | CIRBP-AS1 | 1.13 | $1.8×10^{-4}$ | 1.18 | 0.004 |
| 5811 | PHETA1 | 0.62 | $1.8×10^{-4}$ | 0.31 | 0.025 |
| 5812 | TMUB1 | 0.61 | $1.8×10^{-4}$ | 0.41 | 0.014 |
| 5813 | PHF7 | 0.75 | $1.8×10^{-4}$ | 0.28 | 0.11 |
| 5814 | LINC01081 | 2.73 | $1.8×10^{-4}$ | 4.42 | $1.4×10^{-5}$ |
| 5815 | FAR2 | -1.03 | $1.8×10^{-4}$ | -1.05 | $8.0×10^{-5}$ |
| 5816 | LINC00304 | 1.81 | $1.8×10^{-4}$ | 1.82 | 0.007 |
| 5817 | HECTD2 | -0.48 | $1.8×10^{-4}$ | -0.43 | 0.012 |
| 5818 | ENSG00000251194.2 | -1.93 | $1.8×10^{-4}$ | -1.04 | 0.295 |
| 5819 | ENSG00000265218.1 | -2.29 | $1.8×10^{-4}$ | -0.83 | 0.467 |
| 5820 | SNORA7B | 1.94 | $1.8×10^{-4}$ | 1.97 | 0.019 |
| 5821 | ENSG00000280828.1 | -1.44 | $1.8×10^{-4}$ | -0.82 | 0.023 |
| 5822 | ATAD3B | -0.42 | $1.8×10^{-4}$ | -0.34 | 0.016 |
| 5823 | MID1 | -0.67 | $1.8×10^{-4}$ | -0.53 | $2.5×10^{-4}$ |
| 5824 | ACRBP | 1.20 | $1.8×10^{-4}$ | 0.90 | 0.034 |
| 5825 | MTRNR2L8 | 0.60 | $1.8×10^{-4}$ | 1.08 | $4.3×10^{-6}$ |
| 5826 | SH3TC1 | 1.27 | $1.8×10^{-4}$ | 1.65 | $6.7×10^{-4}$ |
| 5827 | C19ORF47 | -0.39 | $1.8×10^{-4}$ | -0.48 | $9.2×10^{-4}$ |
| 5828 | ZNF524 | 0.83 | $1.8×10^{-4}$ | 0.31 | 0.024 |
| 5829 | PATL1 | -1.45 | $1.8×10^{-4}$ | -0.82 | $3.6×10^{-5}$ |
| 5830 | KRCC1 | 0.30 | $1.8×10^{-4}$ | 0.12 | 0.184 |
| 5831 | COL5A2 | -0.82 | $1.8×10^{-4}$ | -1.04 | $1.4×10^{-6}$ |
| 5832 | EFNA1 | 2.00 | $1.8×10^{-4}$ | 3.19 | $7.5×10^{-5}$ |
| 5833 | FBXO42 | -0.33 | $1.8×10^{-4}$ | -0.35 | $7.7×10^{-4}$ |
| 5834 | DENND5B | -0.90 | $1.8×10^{-4}$ | -0.52 | 0.043 |
| 5835 | PABPC5 | 1.02 | $1.9×10^{-4}$ | 0.51 | 0.027 |
| 5836 | H2BE1 | 2.14 | $1.9×10^{-4}$ | 2.43 | 0.043 |
| 5837 | ENSG00000285647.1 | 2.00 | $1.9×10^{-4}$ | 1.96 | 0.051 |
| 5838 | P2RY11 | 1.18 | $1.9×10^{-4}$ | 2.03 | $6.2×10^{-5}$ |
| 5839 | EIF1 | 0.92 | $1.9×10^{-4}$ | 0.96 | $2.3×10^{-5}$ |
| 5840 | ATP5ME | 0.52 | $1.9×10^{-4}$ | 0.59 | $9.1×10^{-4}$ |
| 5841 | ERVK3-1 | 0.67 | $1.9×10^{-4}$ | 1.07 | $2.3×10^{-6}$ |
| 5842 | PRR13 | 0.35 | $1.9×10^{-4}$ | 0.44 | $1.7×10^{-6}$ |
| 5843 | ENSG00000284428.1 | 0.79 | $1.9×10^{-4}$ | 1.07 | 0.004 |
| 5844 | ZNF8 | -0.58 | $1.9×10^{-4}$ | -0.57 | 0.001 |
| 5845 | ENSG00000259422.1 | 1.92 | $1.9×10^{-4}$ | 1.74 | 0.018 |
| 5846 | RALGAPA2 | -0.85 | $1.9×10^{-4}$ | -1.18 | $4.1×10^{-5}$ |
| 5847 | ENSG00000237429.1 | 2.19 | $1.9×10^{-4}$ | 1.38 | 0.072 |

| Rank | Gene identifier | Versus all log2FC | Versus all q value | Versus healthy log2FC | Versus healthy q value |
| --- | --- | --- | --- | --- | --- |
| 5848 | FANCA | -0.58 | $1.9×10^{-4}$ | -0.77 | $2.9×10^{-4}$ |
| 5849 | NANP | -0.34 | $1.9×10^{-4}$ | -0.29 | 0.043 |
| 5850 | NDUFB8 | 0.36 | $1.9×10^{-4}$ | 0.17 | 0.057 |
| 5851 | NOP16 | 1.01 | $1.9×10^{-4}$ | 1.48 | $2.1×10^{-4}$ |
| 5852 | ZNF500 | 0.56 | $1.9×10^{-4}$ | 0.46 | $7.6×10^{-4}$ |
| 5853 | GCHFR | 1.04 | $1.9×10^{-4}$ | 0.81 | 0.003 |
| 5854 | GOPC | -0.29 | $1.9×10^{-4}$ | -0.19 | 0.059 |
| 5855 | ENSG00000255328.2 | 1.77 | $1.9×10^{-4}$ | 2.71 | $7.5×10^{-4}$ |
| 5856 | ENSG00000288880.1 | 0.77 | $1.9×10^{-4}$ | 1.10 | $5.7×10^{-4}$ |
| 5857 | LYVE1 | 2.45 | $1.9×10^{-4}$ | 3.51 | 0.005 |
| 5858 | DUS1L | 0.31 | $1.9×10^{-4}$ | 0.27 | 0.016 |
| 5859 | SMARCB1 | -0.54 | $1.9×10^{-4}$ | -0.85 | $1.5×10^{-7}$ |
| 5860 | TSLP | 1.88 | $1.9×10^{-4}$ | 3.25 | $1.2×10^{-5}$ |
| 5861 | B4GALT7 | 0.43 | $1.9×10^{-4}$ | 0.28 | 0.04 |
| 5862 | POC1B-AS1 | 0.91 | $1.9×10^{-4}$ | 1.20 | $7.0×10^{-4}$ |
| 5863 | ENSG00000288848.1 | 1.93 | $2.0×10^{-4}$ | 3.16 | $3.8×10^{-4}$ |
| 5864 | PRR22 | 1.00 | $2.0×10^{-4}$ | 0.93 | 0.013 |
| 5865 | GSR | -0.38 | $2.0×10^{-4}$ | -0.34 | $4.5×10^{-4}$ |
| 5866 | C4ORF47 | 1.58 | $2.0×10^{-4}$ | 1.84 | 0.013 |
| 5867 | RAC1 | -0.34 | $2.0×10^{-4}$ | -0.45 | $2.6×10^{-6}$ |
| 5868 | WASH9P | 0.72 | $2.0×10^{-4}$ | 1.05 | $6.1×10^{-5}$ |
| 5869 | ENSG00000226472.8 | 1.86 | $2.0×10^{-4}$ | 2.62 | $1.0×10^{-4}$ |
| 5870 | TRMT61B | -0.48 | $2.0×10^{-4}$ | -0.55 | 0.003 |
| 5871 | CABP1 | 1.72 | $2.0×10^{-4}$ | 2.10 | 0.002 |
| 5872 | RAB9A | -0.84 | $2.0×10^{-4}$ | -0.38 | 0.007 |
| 5873 | ENSG00000258926.2 | 2.26 | $2.0×10^{-4}$ | 4.02 | $4.1×10^{-6}$ |
| 5874 | NIF3L1 | -0.65 | $2.0×10^{-4}$ | -0.87 | $3.3×10^{-5}$ |
| 5875 | ADTRP | 1.33 | $2.0×10^{-4}$ | 1.70 | $4.1×10^{-6}$ |
| 5876 | GSE1 | -0.48 | $2.0×10^{-4}$ | -0.61 | $4.5×10^{-5}$ |
| 5877 | CHM | -0.83 | $2.0×10^{-4}$ | -0.83 | $5.0×10^{-5}$ |
| 5878 | SHLD3 | 0.77 | $2.0×10^{-4}$ | 1.01 | $1.7×10^{-4}$ |
| 5879 | ENSG00000273541.1 | 3.09 | $2.0×10^{-4}$ | 2.74 | 0.124 |
| 5880 | AK9 | -0.60 | $2.0×10^{-4}$ | -0.51 | 0.001 |
| 5881 | TSPAN14 | -0.91 | $2.0×10^{-4}$ | -0.93 | $8.0×10^{-6}$ |
| 5882 | SLC9A1 | 0.45 | $2.0×10^{-4}$ | 0.43 | 0.001 |
| 5883 | ENSG00000279108.1 | 0.81 | $2.0×10^{-4}$ | 0.71 | 0.059 |
| 5884 | ZHX2 | -1.01 | $2.0×10^{-4}$ | -0.65 | $5.1×10^{-4}$ |
| 5885 | RPSAP52 | -1.41 | $2.0×10^{-4}$ | -0.82 | 0.001 |
| 5886 | ENSG00000288956.1 | 2.12 | $2.0×10^{-4}$ | 2.21 | 0.012 |
| 5887 | CFAP45 | -1.13 | $2.0×10^{-4}$ | -0.64 | 0.06 |
| 5888 | TGS1 | -0.76 | $2.0×10^{-4}$ | -0.35 | 0.005 |
| 5889 | WHRN | 1.14 | $2.0×10^{-4}$ | 1.80 | $1.2×10^{-6}$ |
| 5890 | LINC01778 | 2.13 | $2.0×10^{-4}$ | 2.05 | 0.007 |
| 5891 | ZNF780B | -0.52 | $2.0×10^{-4}$ | -0.35 | 0.059 |
| 5892 | NOL7 | -0.41 | $2.0×10^{-4}$ | -0.32 | $6.7×10^{-4}$ |
| 5893 | PRDM15 | 0.47 | $2.0×10^{-4}$ | 0.48 | 0.002 |
| 5894 | CEP170B | 0.35 | $2.0×10^{-4}$ | 0.31 | 0.015 |
| 5895 | SDHAF3 | 0.69 | $2.0×10^{-4}$ | 0.26 | 0.049 |
| 5896 | FBN1 | -0.90 | $2.0×10^{-4}$ | -1.11 | $8.5×10^{-6}$ |
| 5897 | SLC41A2 | -1.09 | $2.1×10^{-4}$ | -0.83 | $1.0×10^{-4}$ |

| Rank | Gene identifier | Versus all log2FC | Versus all q value | Versus healthy log2FC | Versus healthy q value |
| --- | --- | --- | --- | --- | --- |
| 5898 | HSPB1 | 0.81 | $2.1×10^{-4}$ | 0.56 | $1.7×10^{-4}$ |
| 5899 | SNHG26 | 0.81 | $2.1×10^{-4}$ | 1.77 | $1.5×10^{-5}$ |
| 5900 | BIRC7 | 2.29 | $2.1×10^{-4}$ | 2.78 | $6.2×10^{-4}$ |
| 5901 | ENSG00000272617.3 | 0.59 | $2.1×10^{-4}$ | 0.94 | $2.6×10^{-4}$ |
| 5902 | SMARCD3 | 0.80 | $2.1×10^{-4}$ | 0.31 | 0.004 |
| 5903 | SUGT1P3 | 1.42 | $2.1×10^{-4}$ | 1.68 | 0.013 |
| 5904 | PPP1R14B-AS1 | 0.62 | $2.1×10^{-4}$ | 0.54 | 0.002 |
| 5905 | ENSG00000161132.6 | 1.66 | $2.1×10^{-4}$ | 1.85 | 0.011 |
| 5906 | NRDC | -0.44 | $2.1×10^{-4}$ | -0.53 | $2.0×10^{-6}$ |
| 5907 | SLC47A1 | 0.80 | $2.1×10^{-4}$ | 0.28 | 0.018 |
| 5908 | ENSG00000284954.1 | 1.04 | $2.1×10^{-4}$ | 0.71 | 0.004 |
| 5909 | SLC4A3 | 0.96 | $2.1×10^{-4}$ | 0.44 | 0.039 |
| 5910 | ZNF347 | -0.56 | $2.1×10^{-4}$ | -0.55 | 0.004 |
| 5911 | C11ORF49 | -0.75 | $2.1×10^{-4}$ | -0.96 | $1.0×10^{-6}$ |
| 5912 | RDX | -0.31 | $2.1×10^{-4}$ | -0.45 | $8.8×10^{-5}$ |
| 5913 | LMNB1 | -1.39 | $2.1×10^{-4}$ | -2.11 | $9.1×10^{-7}$ |
| 5914 | MTG2 | 0.40 | $2.1×10^{-4}$ | 0.52 | $3.6×10^{-5}$ |
| 5915 | FITM1 | 1.82 | $2.1×10^{-4}$ | 2.50 | 0.002 |
| 5916 | WRAP73 | 0.78 | $2.1×10^{-4}$ | 0.44 | $8.8×10^{-4}$ |
| 5917 | ERMP1 | 0.54 | $2.1×10^{-4}$ | 0.25 | 0.018 |
| 5918 | NUDT9 | 0.30 | $2.1×10^{-4}$ | 0.26 | 0.003 |
| 5919 | TRAPPC1 | 0.71 | $2.1×10^{-4}$ | 0.33 | 0.002 |
| 5920 | EP300-AS1 | 1.86 | $2.1×10^{-4}$ | 0.81 | 0.297 |
| 5921 | WDR19 | -0.57 | $2.1×10^{-4}$ | -0.74 | $4.2×10^{-4}$ |
| 5922 | MINAR1 | -0.58 | $2.1×10^{-4}$ | -0.55 | 0.006 |
| 5923 | ENSG00000232194.1 | 2.28 | $2.1×10^{-4}$ | 2.86 | $2.1×10^{-4}$ |
| 5924 | NUS1 | -0.43 | $2.1×10^{-4}$ | -0.43 | $4.0×10^{-5}$ |
| 5925 | ENSG00000231652.2 | -0.90 | $2.1×10^{-4}$ | -1.37 | $6.0×10^{-6}$ |
| 5926 | MRPL40 | 0.26 | $2.1×10^{-4}$ | 0.23 | 0.022 |
| 5927 | RNF168 | -0.55 | $2.1×10^{-4}$ | -0.82 | $2.1×10^{-5}$ |
| 5928 | MCRIP1 | 0.76 | $2.1×10^{-4}$ | 0.41 | 0.003 |
| 5929 | NR1H2 | -0.41 | $2.1×10^{-4}$ | -0.29 | $7.8×10^{-4}$ |
| 5930 | LINC00605 | 2.07 | $2.1×10^{-4}$ | 2.86 | $4.4×10^{-4}$ |
| 5931 | ENSG00000255330.9 | -0.95 | $2.1×10^{-4}$ | -0.66 | 0.004 |
| 5932 | EED | -0.77 | $2.1×10^{-4}$ | -0.50 | $1.6×10^{-4}$ |
| 5933 | ENSG00000288776.1 | 2.10 | $2.2×10^{-4}$ | 2.09 | 0.006 |
| 5934 | NIPAL4 | 2.35 | $2.2×10^{-4}$ | 3.84 | $5.9×10^{-5}$ |
| 5935 | SEPTIN5 | 1.23 | $2.2×10^{-4}$ | 0.85 | $1.8×10^{-5}$ |
| 5936 | ENSG00000250132.6 | -0.63 | $2.2×10^{-4}$ | -0.87 | $1.1×10^{-4}$ |
| 5937 | LINC01512 | 2.91 | $2.2×10^{-4}$ | 3.54 | $1.3×10^{-4}$ |
| 5938 | ARMH1 | 1.11 | $2.2×10^{-4}$ | 1.08 | $3.9×10^{-4}$ |
| 5939 | LRRC8C-DT | 0.82 | $2.2×10^{-4}$ | 1.04 | $3.1×10^{-4}$ |
| 5940 | HGFAC | 1.96 | $2.2×10^{-4}$ | 2.69 | 0.003 |
| 5941 | ZNF775 | 0.71 | $2.2×10^{-4}$ | 0.38 | 0.014 |
| 5942 | TEX10 | -0.89 | $2.2×10^{-4}$ | -0.61 | $8.1×10^{-5}$ |
| 5943 | PPP1R10 | -1.04 | $2.2×10^{-4}$ | -0.59 | $3.3×10^{-5}$ |
| 5944 | ENSG00000271751.1 | 2.08 | $2.2×10^{-4}$ | 2.13 | 0.007 |
| 5945 | NME1 | 0.61 | $2.2×10^{-4}$ | 0.40 | 0.057 |
| 5946 | C9ORF64 | -0.48 | $2.2×10^{-4}$ | -0.39 | 0.001 |
| 5947 | TSKU-AS1 | 1.44 | $2.2×10^{-4}$ | 1.38 | 0.058 |

| Rank | Gene identifier | Versus all log2FC | Versus all q value | Versus healthy log2FC | Versus healthy q value |
| --- | --- | --- | --- | --- | --- |
| 5948 | NAPSA | 1.57 | $2.2×10^{-4}$ | 2.05 | 0.003 |
| 5949 | LINC00672 | 1.19 | $2.2×10^{-4}$ | 1.21 | 0.019 |
| 5950 | DROSHA | -0.85 | $2.2×10^{-4}$ | -0.90 | $1.2×10^{-5}$ |
| 5951 | GAS6-DT | 0.56 | $2.2×10^{-4}$ | 0.40 | 0.003 |
| 5952 | RNF216P1 | -0.46 | $2.2×10^{-4}$ | -0.38 | 0.002 |
| 5953 | ENSG00000256029.6 | 1.32 | $2.2×10^{-4}$ | 1.45 | 0.003 |
| 5954 | CDCA8 | -0.93 | $2.2×10^{-4}$ | -1.46 | $1.5×10^{-6}$ |
| 5955 | ENSG00000285978.1 | 1.91 | $2.2×10^{-4}$ | 2.17 | 0.006 |
| 5956 | RNF141 | 0.52 | $2.2×10^{-4}$ | 0.21 | 0.007 |
| 5957 | ARHGAP31 | -0.58 | $2.2×10^{-4}$ | -0.64 | $1.6×10^{-4}$ |
| 5958 | ENSG00000254551.1 | 2.05 | $2.2×10^{-4}$ | 2.84 | 0.001 |
| 5959 | ZNF800 | -0.41 | $2.3×10^{-4}$ | -0.17 | 0.139 |
| 5960 | ENSG00000203279.5 | 2.00 | $2.3×10^{-4}$ | 2.84 | $3.9×10^{-4}$ |
| 5961 | SOCAR | 1.13 | $2.3×10^{-4}$ | 1.55 | $7.0×10^{-5}$ |
| 5962 | ENSG00000277534.1 | 0.78 | $2.3×10^{-4}$ | 0.95 | 0.002 |
| 5963 | THRA | -0.85 | $2.3×10^{-4}$ | -1.00 | $5.8×10^{-7}$ |
| 5964 | EGLN1 | -0.91 | $2.3×10^{-4}$ | -0.46 | $5.5×10^{-5}$ |
| 5965 | ENSG00000285829.1 | 1.89 | $2.3×10^{-4}$ | 1.53 | 0.163 |
| 5966 | NLGN1 | -1.06 | $2.3×10^{-4}$ | -1.65 | $4.2×10^{-6}$ |
| 5967 | LZTR1 | 0.46 | $2.3×10^{-4}$ | 0.28 | $4.0×10^{-4}$ |
| 5968 | ORAI2 | 0.59 | $2.3×10^{-4}$ | 0.20 | 0.028 |
| 5969 | MICE | 0.74 | $2.3×10^{-4}$ | 1.02 | $3.4×10^{-4}$ |
| 5970 | ENSG00000270504.1 | 0.54 | $2.3×10^{-4}$ | 0.51 | 0.008 |
| 5971 | EIF4EBP3 | 0.60 | $2.3×10^{-4}$ | 0.51 | 0.026 |
| 5972 | ENSG00000230387.5 | 1.86 | $2.3×10^{-4}$ | 3.08 | 0.002 |
| 5973 | IFT140 | -0.83 | $2.3×10^{-4}$ | -1.10 | $1.3×10^{-5}$ |
| 5974 | SPAG7 | 0.35 | $2.3×10^{-4}$ | 0.21 | 0.019 |
| 5975 | ENSG00000286837.1 | 1.78 | $2.3×10^{-4}$ | 2.97 | $8.2×10^{-5}$ |
| 5976 | KIF15 | -1.11 | $2.3×10^{-4}$ | -1.76 | $4.0×10^{-6}$ |
| 5977 | PDE4DIPP1 | -1.39 | $2.3×10^{-4}$ | -1.02 | 0.086 |
| 5978 | OTUD7B | -0.60 | $2.3×10^{-4}$ | -0.31 | 0.017 |
| 5979 | POU2F2-AS1 | 1.29 | $2.3×10^{-4}$ | 2.32 | $2.7×10^{-4}$ |
| 5980 | ENSG00000287356.1 | 1.19 | $2.3×10^{-4}$ | 2.01 | 0.006 |
| 5981 | TFRC | 0.82 | $2.3×10^{-4}$ | 0.53 | $7.3×10^{-4}$ |
| 5982 | MSANTD1 | 1.53 | $2.3×10^{-4}$ | 2.06 | 0.002 |
| 5983 | TICRR | -0.98 | $2.3×10^{-4}$ | -1.26 | $1.7×10^{-4}$ |
| 5984 | DNLZ | 0.44 | $2.3×10^{-4}$ | 0.29 | 0.164 |
| 5985 | RNF152 | 0.72 | $2.3×10^{-4}$ | 0.56 | $4.3×10^{-5}$ |
| 5986 | RPL23A | 0.31 | $2.3×10^{-4}$ | 0.24 | 0.039 |
| 5987 | ENSG00000279064.1 | 1.79 | $2.3×10^{-4}$ | 0.57 | 0.171 |
| 5988 | JADE3 | -0.52 | $2.3×10^{-4}$ | -0.84 | $6.8×10^{-5}$ |
| 5989 | CARD19 | 0.48 | $2.3×10^{-4}$ | 0.27 | 0.024 |
| 5990 | COX16 | 0.31 | $2.3×10^{-4}$ | 0.26 | 0.011 |
| 5991 | ZFP2 | -1.32 | $2.3×10^{-4}$ | -1.85 | $4.5×10^{-5}$ |
| 5992 | SPCS2 | -0.37 | $2.3×10^{-4}$ | -0.23 | 0.025 |
| 5993 | ENSG00000274964.1 | -1.16 | $2.4×10^{-4}$ | -1.30 | $3.8×10^{-4}$ |
| 5994 | ENSG00000288756.1 | 1.63 | $2.4×10^{-4}$ | 1.42 | 0.036 |
| 5995 | LNCOG | 1.60 | $2.4×10^{-4}$ | 1.48 | $2.4×10^{-4}$ |
| 5996 | CHMP1A | -0.26 | $2.4×10^{-4}$ | -0.17 | 0.006 |
| 5997 | TMEM50B | -0.41 | $2.4×10^{-4}$ | -0.50 | $2.8×10^{-4}$ |

| Rank | Gene identifier | Versus all log2FC | Versus all q value | Versus healthy log2FC | Versus healthy q value |
| --- | --- | --- | --- | --- | --- |
| 5998 | FKBP14 | 0.89 | $2.4×10^{-4}$ | 0.42 | $8.2×10^{-4}$ |
| 5999 | IFFO1 | -0.91 | $2.4×10^{-4}$ | -1.28 | $2.8×10^{-6}$ |
| 6000 | EFR3A | -0.58 | $2.4×10^{-4}$ | -0.49 | $4.0×10^{-5}$ |
| 6001 | TACSTD2 | 1.94 | $2.4×10^{-4}$ | 2.64 | $3.5×10^{-5}$ |
| 6002 | DYNC1I2 | -0.50 | $2.4×10^{-4}$ | -0.74 | $3.0×10^{-6}$ |
| 6003 | ENSG00000275897.1 | 1.95 | $2.4×10^{-4}$ | 2.46 | $6.9×10^{-4}$ |
| 6004 | HLA-DMA | 0.94 | $2.4×10^{-4}$ | 0.81 | 0.019 |
| 6005 | GAS5 | 0.61 | $2.4×10^{-4}$ | 0.69 | $3.1×10^{-5}$ |
| 6006 | LYRM1 | 0.36 | $2.4×10^{-4}$ | 0.36 | 0.015 |
| 6007 | ENSG00000272203.1 | 1.33 | $2.4×10^{-4}$ | 1.45 | 0.075 |
| 6008 | FAM91A1 | -0.58 | $2.4×10^{-4}$ | -0.52 | $6.5×10^{-4}$ |
| 6009 | COMMD4P1 | 2.02 | $2.4×10^{-4}$ | 1.44 | 0.117 |
| 6010 | AURKA | -0.81 | $2.4×10^{-4}$ | -0.81 | $1.4×10^{-5}$ |
| 6011 | SLC1A4 | 1.22 | $2.4×10^{-4}$ | 1.20 | $8.9×10^{-6}$ |
| 6012 | TIPARP | -1.19 | $2.4×10^{-4}$ | -0.64 | $2.6×10^{-5}$ |
| 6013 | H2BC6 | 1.25 | $2.4×10^{-4}$ | 2.10 | $6.4×10^{-4}$ |
| 6014 | ENSG00000285872.2 | 1.62 | $2.4×10^{-4}$ | 1.79 | 0.014 |
| 6015 | ENSG00000269547.1 | 3.32 | $2.4×10^{-4}$ | 4.41 | 0.003 |
| 6016 | HLA-DPB1 | 0.75 | $2.4×10^{-4}$ | 0.57 | 0.001 |
| 6017 | DCAF12 | -0.48 | $2.4×10^{-4}$ | -0.31 | $7.1×10^{-4}$ |
| 6018 | FAM214A | -0.55 | $2.4×10^{-4}$ | -0.60 | 0.003 |
| 6019 | FBF1 | 0.52 | $2.4×10^{-4}$ | 0.22 | 0.067 |
| 6020 | TSN | 0.58 | $2.5×10^{-4}$ | 0.38 | $7.1×10^{-5}$ |
| 6021 | F2RL2 | 1.31 | $2.5×10^{-4}$ | 2.01 | $2.6×10^{-5}$ |
| 6022 | NDOR1 | 0.46 | $2.5×10^{-4}$ | 0.65 | $1.5×10^{-4}$ |
| 6023 | ZBTB12 | -0.55 | $2.5×10^{-4}$ | -0.68 | $2.4×10^{-4}$ |
| 6024 | ZNF436 | 0.54 | $2.5×10^{-4}$ | 0.41 | 0.003 |
| 6025 | LEF1-AS1 | 1.85 | $2.5×10^{-4}$ | 1.81 | 0.02 |
| 6026 | IER5L | 1.03 | $2.5×10^{-4}$ | 0.63 | $8.5×10^{-4}$ |
| 6027 | PRRG1 | -0.66 | $2.5×10^{-4}$ | -0.29 | 0.05 |
| 6028 | NCOA5 | -0.40 | $2.5×10^{-4}$ | -0.31 | 0.01 |
| 6029 | SMARCA4 | -0.50 | $2.5×10^{-4}$ | -0.78 | $1.7×10^{-6}$ |
| 6030 | BHLHA15 | 2.14 | $2.5×10^{-4}$ | 3.26 | $6.7×10^{-5}$ |
| 6031 | RCCD1-AS1 | 2.10 | $2.5×10^{-4}$ | 1.06 | 0.246 |
| 6032 | TBX19 | -1.18 | $2.5×10^{-4}$ | -0.85 | 0.002 |
| 6033 | RPS6KB1 | -0.77 | $2.5×10^{-4}$ | -0.54 | 0.001 |
| 6034 | ENSG00000246731.3 | -1.50 | $2.5×10^{-4}$ | -1.12 | 0.005 |
| 6035 | ENSG00000237640.1 | 1.71 | $2.5×10^{-4}$ | 1.86 | 0.037 |
| 6036 | TTC36 | 2.06 | $2.5×10^{-4}$ | 0.93 | 0.287 |
| 6037 | ENSG00000260273.1 | 1.96 | $2.5×10^{-4}$ | 2.27 | 0.006 |
| 6038 | PRXL2C | -0.84 | $2.5×10^{-4}$ | -1.06 | $4.8×10^{-6}$ |
| 6039 | NDUFS7 | 0.34 | $2.5×10^{-4}$ | 0.13 | 0.268 |
| 6040 | ACBD6 | -0.54 | $2.5×10^{-4}$ | -0.88 | $1.6×10^{-6}$ |
| 6041 | NAP1L2 | 1.65 | $2.5×10^{-4}$ | 1.09 | 0.017 |
| 6042 | ENSG00000258976.1 | 1.37 | $2.5×10^{-4}$ | 1.26 | 0.028 |
| 6043 | ZFYVE26 | -1.73 | $2.5×10^{-4}$ | -0.96 | $1.4×10^{-5}$ |
| 6044 | HOOK3 | -0.69 | $2.5×10^{-4}$ | -1.09 | $3.0×10^{-5}$ |
| 6045 | RPL22 | 0.42 | $2.5×10^{-4}$ | 0.29 | $4.8×10^{-4}$ |
| 6046 | GOLGA2P5 | 1.08 | $2.5×10^{-4}$ | 1.66 | $2.7×10^{-5}$ |
| 6047 | ABHD17C | -1.23 | $2.5×10^{-4}$ | -0.47 | 0.004 |

| Rank | Gene identifier | Versus all log2FC | Versus all q value | Versus healthy log2FC | Versus healthy q value |
| --- | --- | --- | --- | --- | --- |
| 6048 | ENSG00000287763.1 | 1.03 | $2.6×10^{-4}$ | 1.60 | $1.9×10^{-4}$ |
| 6049 | ENSG00000265907.2 | 1.98 | $2.6×10^{-4}$ | 2.78 | $3.8×10^{-4}$ |
| 6050 | DDX50P2 | -1.65 | $2.6×10^{-4}$ | -2.11 | 0.001 |
| 6051 | ENSG00000273014.1 | 1.11 | $2.6×10^{-4}$ | 1.08 | 0.006 |
| 6052 | ENSG00000276651.1 | 2.02 | $2.6×10^{-4}$ | 2.61 | 0.005 |
| 6053 | AFP | 1.65 | $2.6×10^{-4}$ | 2.04 | $9.6×10^{-4}$ |
| 6054 | ENSG00000287785.1 | 1.69 | $2.6×10^{-4}$ | 2.35 | 0.002 |
| 6055 | ZNF791 | -0.36 | $2.6×10^{-4}$ | -0.26 | 0.005 |
| 6056 | RUVBL2 | 0.40 | $2.6×10^{-4}$ | 0.29 | 0.028 |
| 6057 | IL1RL2 | 1.06 | $2.6×10^{-4}$ | 1.73 | $9.8×10^{-5}$ |
| 6058 | CAPN13 | 2.09 | $2.6×10^{-4}$ | 3.11 | $5.1×10^{-4}$ |
| 6059 | ENSG00000273454.1 | 2.06 | $2.6×10^{-4}$ | 2.60 | $9.7×10^{-4}$ |
| 6060 | PAK4 | -0.34 | $2.6×10^{-4}$ | -0.25 | 0.003 |
| 6061 | PUS10 | -0.58 | $2.6×10^{-4}$ | -0.78 | $1.1×10^{-4}$ |
| 6062 | VCPIP1 | -0.68 | $2.6×10^{-4}$ | -0.30 | 0.005 |
| 6063 | YIPF3 | 0.41 | $2.6×10^{-4}$ | 0.35 | 0.003 |
| 6064 | ENSG00000253214.3 | 1.48 | $2.6×10^{-4}$ | 1.43 | 0.018 |
| 6065 | ELF4 | -0.65 | $2.6×10^{-4}$ | -0.46 | $7.5×10^{-5}$ |
| 6066 | ENSG00000258728.2 | 1.26 | $2.6×10^{-4}$ | 1.18 | $3.0×10^{-6}$ |
| 6067 | TAF9B | 1.06 | $2.6×10^{-4}$ | 0.23 | 0.045 |
| 6068 | MLF1 | 0.97 | $2.6×10^{-4}$ | 0.66 | $1.4×10^{-4}$ |
| 6069 | NME2 | 0.30 | $2.6×10^{-4}$ | 0.21 | 0.042 |
| 6070 | NPHP4 | -0.71 | $2.6×10^{-4}$ | -0.96 | $2.8×10^{-6}$ |
| 6071 | ENSG00000288904.1 | 1.32 | $2.6×10^{-4}$ | 1.06 | 0.021 |
| 6072 | POLR2E | 0.32 | $2.6×10^{-4}$ | 0.21 | 0.021 |
| 6073 | HNRNPH3 | -0.83 | $2.6×10^{-4}$ | -0.47 | $2.8×10^{-5}$ |
| 6074 | ENSG00000264148.1 | 1.83 | $2.6×10^{-4}$ | 1.31 | 0.093 |
| 6075 | RFPL3S | 1.74 | $2.6×10^{-4}$ | 2.96 | 0.007 |
| 6076 | ENSG00000260398.1 | 1.93 | $2.6×10^{-4}$ | 1.49 | 0.068 |
| 6077 | ZFAND2A-DT | 0.72 | $2.7×10^{-4}$ | 0.43 | 0.005 |
| 6078 | ENSG00000239300.6 | 2.03 | $2.7×10^{-4}$ | 1.92 | 0.034 |
| 6079 | ENSG00000230454.1 | 1.09 | $2.7×10^{-4}$ | 1.05 | 0.006 |
| 6080 | MAGI1-IT1 | 2.12 | $2.7×10^{-4}$ | 1.72 | 0.02 |
| 6081 | LIN54 | -0.57 | $2.7×10^{-4}$ | -0.72 | $3.0×10^{-4}$ |
| 6082 | PSMD7-DT | 1.85 | $2.7×10^{-4}$ | 3.08 | $3.5×10^{-5}$ |
| 6083 | ZCCHC24 | -0.75 | $2.7×10^{-4}$ | -0.81 | $5.6×10^{-6}$ |
| 6084 | INHBA-AS1 | 2.25 | $2.7×10^{-4}$ | 3.64 | $1.6×10^{-4}$ |
| 6085 | TRPM8 | 1.55 | $2.7×10^{-4}$ | 1.89 | $4.3×10^{-4}$ |
| 6086 | DNPEP | -0.73 | $2.7×10^{-4}$ | -0.48 | $2.1×10^{-5}$ |
| 6087 | ADGRL1-AS1 | 0.59 | $2.7×10^{-4}$ | 0.52 | 0.002 |
| 6088 | PSMB11 | 1.84 | $2.7×10^{-4}$ | 2.19 | 0.01 |
| 6089 | RUBCN | -1.26 | $2.7×10^{-4}$ | -0.71 | $5.3×10^{-5}$ |
| 6090 | ATXN7L1 | -1.59 | $2.7×10^{-4}$ | -0.77 | $2.8×10^{-4}$ |
| 6091 | ARL8B | -0.70 | $2.7×10^{-4}$ | -0.47 | $2.2×10^{-5}$ |
| 6092 | LDOC1 | 0.82 | $2.7×10^{-4}$ | 0.41 | $7.8×10^{-5}$ |
| 6093 | IP6K3 | 2.28 | $2.7×10^{-4}$ | 1.89 | 0.01 |
| 6094 | ENSG00000261019.1 | 1.99 | $2.7×10^{-4}$ | 2.60 | 0.003 |
| 6095 | ENSG00000277368.1 | 1.88 | $2.7×10^{-4}$ | 1.73 | 0.042 |
| 6096 | MBTPS1-DT | 0.92 | $2.7×10^{-4}$ | 0.61 | 0.034 |
| 6097 | EIF2AK3-DT | 0.95 | $2.7×10^{-4}$ | 0.69 | 0.029 |

| Rank | Gene identifier | Versus all log2FC | Versus all q value | Versus healthy log2FC | Versus healthy q value |
|---|---|---|---|---|---|
| 6098 | GPR34 | 1.68 | $2.7×10^{-4}$ | 2.02 | 0.016 |
| 6099 | ZNF341 | -0.96 | $2.7×10^{-4}$ | -1.36 | $8.8×10^{-5}$ |
| 6100 | ATP2A2 | -0.51 | $2.8×10^{-4}$ | -0.38 | 0.003 |
| 6101 | SYNE2 | -0.86 | $2.8×10^{-4}$ | -0.80 | $1.3×10^{-4}$ |
| 6102 | PPIAP19 | 2.03 | $2.8×10^{-4}$ | 2.11 | 0.066 |
| 6103 | WARS2 | -0.63 | $2.8×10^{-4}$ | -0.81 | $1.8×10^{-4}$ |
| 6104 | ABCF2-H2BE1 | 0.41 | $2.8×10^{-4}$ | 0.44 | 0.001 |
| 6105 | MIR1302-2HG | 2.11 | $2.8×10^{-4}$ | 1.58 | 0.239 |
| 6106 | RHOBTB2 | 0.93 | $2.8×10^{-4}$ | 0.34 | 0.003 |
| 6107 | TET3 | -0.93 | $2.8×10^{-4}$ | -0.59 | 0.002 |
| 6108 | NOP56 | 0.74 | $2.8×10^{-4}$ | 1.08 | $1.4×10^{-5}$ |
| 6109 | SUPT4H1 | 0.56 | $2.8×10^{-4}$ | 0.79 | $4.3×10^{-6}$ |
| 6110 | ARVCF | 0.92 | $2.8×10^{-4}$ | 0.72 | 0.001 |
| 6111 | MTRNR2L12 | 0.61 | $2.8×10^{-4}$ | 0.98 | $2.0×10^{-4}$ |
| 6112 | SNRNP70 | 0.24 | $2.8×10^{-4}$ | 0.40 | $1.4×10^{-5}$ |
| 6113 | NBN | -1.05 | $2.8×10^{-4}$ | -0.60 | $1.1×10^{-5}$ |
| 6114 | MME | -0.35 | $2.8×10^{-4}$ | -0.19 | 0.007 |
| 6115 | ONECUT2 | 1.90 | $2.8×10^{-4}$ | 3.11 | $3.8×10^{-4}$ |
| 6116 | ABITRAM | 0.49 | $2.8×10^{-4}$ | 0.45 | $8.3×10^{-5}$ |
| 6117 | ENSG00000270124.1 | 1.19 | $2.8×10^{-4}$ | 1.16 | 0.001 |
| 6118 | ZNF496 | -0.83 | $2.8×10^{-4}$ | -0.56 | $2.4×10^{-5}$ |
| 6119 | CXCL14 | 1.85 | $2.8×10^{-4}$ | 3.28 | 0.002 |
| 6120 | EMC10 | 0.41 | $2.8×10^{-4}$ | 0.39 | $2.2×10^{-5}$ |
| 6121 | ENSG00000287264.1 | 1.61 | $2.8×10^{-4}$ | 1.32 | 0.073 |
| 6122 | DLGAP1-AS3 | 1.77 | $2.8×10^{-4}$ | 2.21 | 0.004 |
| 6123 | OGN | 1.88 | $2.8×10^{-4}$ | 0.42 | 0.454 |
| 6124 | ETAA1 | 0.46 | $2.8×10^{-4}$ | 0.20 | 0.165 |
| 6125 | MIR9-1HG | 1.95 | $2.8×10^{-4}$ | 1.52 | 0.064 |
| 6126 | CEBPZOS | 0.31 | $2.8×10^{-4}$ | 0.09 | 0.289 |
| 6127 | CPEB3 | -1.48 | $2.9×10^{-4}$ | -1.01 | 0.004 |
| 6128 | TMEM92-AS1 | 1.65 | $2.9×10^{-4}$ | 2.09 | $8.9×10^{-4}$ |
| 6129 | ENSG00000286326.1 | 2.08 | $2.9×10^{-4}$ | 0.58 | 0.432 |
| 6130 | EDRF1 | -0.37 | $2.9×10^{-4}$ | -0.24 | 0.048 |
| 6131 | ZRANB1 | -0.53 | $2.9×10^{-4}$ | -0.33 | 0.009 |
| 6132 | ZNF814 | -0.55 | $2.9×10^{-4}$ | -0.31 | 0.166 |
| 6133 | HSPA4L | 1.20 | $2.9×10^{-4}$ | 0.80 | $8.5×10^{-5}$ |
| 6134 | SIRT1 | -0.60 | $2.9×10^{-4}$ | -0.49 | $6.3×10^{-4}$ |
| 6135 | ICE2 | -0.53 | $2.9×10^{-4}$ | -0.87 | $3.2×10^{-5}$ |
| 6136 | POC5 | -0.63 | $2.9×10^{-4}$ | -0.49 | 0.017 |
| 6137 | ENSG00000233968.8 | 1.66 | $2.9×10^{-4}$ | 1.97 | 0.011 |
| 6138 | ZDHHC20P1 | 1.97 | $2.9×10^{-4}$ | 1.58 | 0.052 |
| 6139 | PF4V1 | 1.60 | $2.9×10^{-4}$ | 0.74 | 0.087 |
| 6140 | FAM3A | 0.31 | $2.9×10^{-4}$ | 0.11 | 0.214 |
| 6141 | NPC2 | 0.52 | $2.9×10^{-4}$ | 0.44 | $1.2×10^{-4}$ |
| 6142 | ENSG00000279602.1 | 1.64 | $2.9×10^{-4}$ | 2.34 | $6.3×10^{-4}$ |
| 6143 | LSM7 | 0.43 | $2.9×10^{-4}$ | 0.22 | 0.18 |
| 6144 | RAB6A | -0.34 | $2.9×10^{-4}$ | -0.50 | $1.1×10^{-4}$ |
| 6145 | ZNF286A | 0.38 | $3.0×10^{-4}$ | 0.33 | 0.003 |
| 6146 | CIR1 | -0.81 | $3.0×10^{-4}$ | -0.50 | $4.8×10^{-5}$ |
| 6147 | CIT | -1.02 | $3.0×10^{-4}$ | -1.54 | $1.0×10^{-5}$ |

| Rank | Gene identifier | Versus all log2FC | Versus all q value | Versus healthy log2FC | Versus healthy q value |
| --- | --- | --- | --- | --- | --- |
| 6148 | RPS16 | 0.37 | $3.0×10^{-4}$ | 0.34 | 0.006 |
| 6149 | VCL | -0.54 | $3.0×10^{-4}$ | -0.86 | $5.9×10^{-6}$ |
| 6150 | MICA | 0.46 | $3.0×10^{-4}$ | 0.67 | $9.6×10^{-6}$ |
| 6151 | PGM5P2 | -2.01 | $3.0×10^{-4}$ | -0.87 | 0.276 |
| 6152 | MACF1 | -0.48 | $3.0×10^{-4}$ | -0.76 | $1.7×10^{-4}$ |
| 6153 | BCL2L2-PABPN1 | 0.67 | $3.0×10^{-4}$ | 0.55 | 0.019 |
| 6154 | NAXD | 0.24 | $3.0×10^{-4}$ | 0.38 | $3.6×10^{-4}$ |
| 6155 | ATP11C | -0.57 | $3.0×10^{-4}$ | -0.63 | $6.9×10^{-4}$ |
| 6156 | PTCH1 | -0.84 | $3.0×10^{-4}$ | -0.68 | 0.002 |
| 6157 | GNA13 | -0.38 | $3.0×10^{-4}$ | -0.37 | $6.7×10^{-4}$ |
| 6158 | ENSG00000256591.5 | -0.86 | $3.0×10^{-4}$ | -0.12 | 0.778 |
| 6159 | UBE2CP2 | 2.05 | $3.0×10^{-4}$ | 2.56 | $8.3×10^{-4}$ |
| 6160 | TGOLN2 | 0.33 | $3.0×10^{-4}$ | 0.31 | $6.2×10^{-5}$ |
| 6161 | SMIM15-AS1 | 0.87 | $3.0×10^{-4}$ | 0.84 | 0.034 |
| 6162 | ENSG00000271533.1 | -1.21 | $3.0×10^{-4}$ | -0.80 | 0.092 |
| 6163 | POFUT1 | 0.42 | $3.0×10^{-4}$ | 0.15 | 0.028 |
| 6164 | PARD6G | 1.35 | $3.0×10^{-4}$ | 0.67 | 0.009 |
| 6165 | EIF4E | -0.57 | $3.0×10^{-4}$ | -0.40 | 0.003 |
| 6166 | SAXO1 | -1.80 | $3.0×10^{-4}$ | -2.36 | 0.004 |
| 6167 | DNAH8 | -2.10 | $3.0×10^{-4}$ | -0.99 | 0.175 |
| 6168 | ENSG00000260077.1 | 0.74 | $3.0×10^{-4}$ | 0.67 | 0.002 |
| 6169 | ZNRF2P1 | 0.54 | $3.1×10^{-4}$ | 0.31 | 0.124 |
| 6170 | VBP1 | 0.40 | $3.1×10^{-4}$ | 0.19 | 0.041 |
| 6171 | FAM71E1 | 1.57 | $3.1×10^{-4}$ | 1.93 | 0.014 |
| 6172 | MRPL58 | 0.37 | $3.1×10^{-4}$ | 0.41 | 0.003 |
| 6173 | TBL1XR1 | -0.80 | $3.1×10^{-4}$ | -1.28 | $7.5×10^{-7}$ |
| 6174 | CHKB-DT | 0.83 | $3.1×10^{-4}$ | 0.56 | 0.108 |
| 6175 | ENSG00000238260.2 | 1.51 | $3.1×10^{-4}$ | 1.05 | 0.022 |
| 6176 | ENSG00000274414.1 | 1.70 | $3.1×10^{-4}$ | 1.74 | 0.013 |
| 6177 | ALKAL2 | -2.27 | $3.1×10^{-4}$ | -0.95 | 0.171 |
| 6178 | PDCL | 0.40 | $3.1×10^{-4}$ | 0.39 | $3.0×10^{-4}$ |
| 6179 | ARHGDIB | 1.40 | $3.1×10^{-4}$ | 0.58 | 0.178 |
| 6180 | LINC02660 | 2.12 | $3.1×10^{-4}$ | 3.67 | $1.8×10^{-4}$ |
| 6181 | USP37 | -0.62 | $3.1×10^{-4}$ | -0.39 | 0.027 |
| 6182 | ZNF267 | -2.00 | $3.1×10^{-4}$ | -0.90 | $1.0×10^{-4}$ |
| 6183 | SNX27 | -0.78 | $3.1×10^{-4}$ | -0.43 | 0.002 |
| 6184 | MORN2 | 0.34 | $3.1×10^{-4}$ | 0.40 | 0.001 |
| 6185 | MBLAC2 | 0.79 | $3.1×10^{-4}$ | 0.35 | 0.009 |
| 6186 | GRPEL1 | 0.95 | $3.1×10^{-4}$ | 1.43 | $9.4×10^{-6}$ |
| 6187 | ARMC10 | -0.31 | $3.2×10^{-4}$ | -0.31 | 0.002 |
| 6188 | CLEC2B | -0.96 | $3.2×10^{-4}$ | -0.46 | $5.7×10^{-4}$ |
| 6189 | PPP1R12C | 0.32 | $3.2×10^{-4}$ | 0.40 | 0.004 |
| 6190 | CWF19L1 | -0.60 | $3.2×10^{-4}$ | -0.22 | 0.038 |
| 6191 | RBM14 | -0.70 | $3.2×10^{-4}$ | -0.80 | $2.8×10^{-6}$ |
| 6192 | HIGD1A | 0.34 | $3.2×10^{-4}$ | 0.37 | $7.6×10^{-4}$ |
| 6193 | BRD4 | -0.61 | $3.2×10^{-4}$ | -0.35 | $3.7×10^{-4}$ |
| 6194 | ENSG00000272356.1 | 1.13 | $3.2×10^{-4}$ | 1.46 | 0.029 |
| 6195 | ZGPAT | -0.55 | $3.2×10^{-4}$ | -0.51 | $1.7×10^{-4}$ |
| 6196 | RPSAP58 | 0.61 | $3.2×10^{-4}$ | 0.22 | 0.043 |
| 6197 | HACE1 | -0.53 | $3.2×10^{-4}$ | -0.77 | $6.8×10^{-5}$ |

| Rank | Gene identifier | Versus all log2FC | Versus all q value | Versus healthy log2FC | Versus healthy q value |
| --- | --- | --- | --- | --- | --- |
| 6198 | ADAL | 0.56 | $3.2×10^{-4}$ | 0.13 | 0.211 |
| 6199 | SOD1 | 0.35 | $3.2×10^{-4}$ | 0.31 | 0.001 |
| 6200 | ALPK1 | -1.06 | $3.2×10^{-4}$ | -0.44 | 0.011 |
| 6201 | C8ORF76 | 0.46 | $3.2×10^{-4}$ | 0.61 | $5.4×10^{-5}$ |
| 6202 | NOL8 | -0.46 | $3.2×10^{-4}$ | -0.29 | 0.021 |
| 6203 | CTF1 | 0.72 | $3.2×10^{-4}$ | 0.57 | $1.6×10^{-4}$ |
| 6204 | ENSG00000280219.1 | 1.14 | $3.2×10^{-4}$ | 1.57 | $8.4×10^{-4}$ |
| 6205 | MRPL20 | -0.37 | $3.2×10^{-4}$ | -0.46 | $5.7×10^{-4}$ |
| 6206 | ENSG00000279246.1 | 1.69 | $3.3×10^{-4}$ | 2.39 | 0.003 |
| 6207 | OGA | -0.60 | $3.3×10^{-4}$ | -0.22 | 0.04 |
| 6208 | AKR1A1 | 0.46 | $3.3×10^{-4}$ | 0.13 | 0.27 |
| 6209 | FBXO32 | -1.55 | $3.3×10^{-4}$ | -0.46 | 0.04 |
| 6210 | FAM90A2P | 2.33 | $3.3×10^{-4}$ | 2.97 | 0.008 |
| 6211 | KIFC1 | -0.96 | $3.3×10^{-4}$ | -1.57 | $1.3×10^{-6}$ |
| 6212 | GAK | -0.46 | $3.3×10^{-4}$ | -0.22 | 0.003 |
| 6213 | MYOF | -0.52 | $3.3×10^{-4}$ | -0.60 | $1.4×10^{-4}$ |
| 6214 | MED14 | -0.57 | $3.3×10^{-4}$ | -0.80 | $6.4×10^{-5}$ |
| 6215 | GRHL1 | 1.01 | $3.3×10^{-4}$ | 1.22 | 0.001 |
| 6216 | H3-3A | 0.76 | $3.4×10^{-4}$ | 0.35 | $9.9×10^{-5}$ |
| 6217 | CCDC57 | -0.41 | $3.4×10^{-4}$ | -0.26 | 0.065 |
| 6218 | LINC01929 | 2.13 | $3.4×10^{-4}$ | 2.49 | 0.004 |
| 6219 | CLPTM1 | 0.46 | $3.4×10^{-4}$ | 0.54 | $3.0×10^{-5}$ |
| 6220 | STAG3L2 | -0.67 | $3.4×10^{-4}$ | -0.69 | $3.1×10^{-4}$ |
| 6221 | ANKRD36 | -0.62 | $3.4×10^{-4}$ | -0.67 | 0.005 |
| 6222 | ADAM17 | -0.82 | $3.4×10^{-4}$ | -0.33 | 0.001 |
| 6223 | NIPAL1 | 2.15 | $3.4×10^{-4}$ | 4.01 | $3.2×10^{-5}$ |
| 6224 | ENSG00000183154.1 | 1.95 | $3.4×10^{-4}$ | 2.29 | 0.006 |
| 6225 | ENSG00000226465.4 | 1.95 | $3.4×10^{-4}$ | 2.41 | 0.001 |
| 6226 | ENSG00000289361.1 | -1.31 | $3.4×10^{-4}$ | -1.54 | 0.017 |
| 6227 | AZI2 | -0.31 | $3.4×10^{-4}$ | -0.18 | 0.044 |
| 6228 | TIAF1 | -0.63 | $3.4×10^{-4}$ | -0.72 | 0.002 |
| 6229 | SP2-DT | 0.51 | $3.4×10^{-4}$ | 0.50 | 0.008 |
| 6230 | ENSG00000279744.1 | 1.54 | $3.4×10^{-4}$ | 2.39 | $8.0×10^{-4}$ |
| 6231 | BSCL2 | 0.84 | $3.4×10^{-4}$ | 0.73 | $5.1×10^{-4}$ |
| 6232 | COLCA1 | 1.81 | $3.5×10^{-4}$ | 2.53 | $9.3×10^{-4}$ |
| 6233 | ENSG00000249664.1 | 1.66 | $3.5×10^{-4}$ | 1.77 | 0.005 |
| 6234 | ENSG00000261625.1 | 1.26 | $3.5×10^{-4}$ | 0.64 | 0.064 |
| 6235 | LINC00205 | -0.82 | $3.5×10^{-4}$ | -1.28 | $4.5×10^{-7}$ |
| 6236 | PIK3C2B | -1.58 | $3.5×10^{-4}$ | -1.74 | $2.3×10^{-5}$ |
| 6237 | TNFRSF10A-DT | 0.97 | $3.5×10^{-4}$ | 0.72 | 0.02 |
| 6238 | MPPE1 | 0.77 | $3.5×10^{-4}$ | 0.35 | $6.4×10^{-4}$ |
| 6239 | ENSG00000224376.2 | -1.48 | $3.5×10^{-4}$ | -1.27 | 0.02 |
| 6240 | ENSG00000275202.1 | 1.50 | $3.5×10^{-4}$ | 2.83 | $3.0×10^{-6}$ |
| 6241 | LHX3 | 1.97 | $3.6×10^{-4}$ | 1.48 | 0.188 |
| 6242 | MTCO3P12 | 0.84 | $3.6×10^{-4}$ | 0.58 | 0.003 |
| 6243 | MT-CYB | 0.91 | $3.6×10^{-4}$ | 0.65 | 0.001 |
| 6244 | C8B | 1.71 | $3.6×10^{-4}$ | 2.02 | 0.019 |
| 6245 | LINC00674 | 0.52 | $3.6×10^{-4}$ | 0.17 | 0.125 |
| 6246 | ENSG00000261447.1 | 2.08 | $3.6×10^{-4}$ | 1.52 | 0.057 |
| 6247 | LIMD2 | -1.41 | $3.6×10^{-4}$ | -1.07 | $2.0×10^{-5}$ |

| Rank | Gene identifier | Versus all log2FC | Versus all q value | Versus healthy log2FC | Versus healthy q value |
| --- | --- | --- | --- | --- | --- |
| 6248 | TMEM105 | 2.11 | $3.6×10^{-4}$ | 2.52 | 0.007 |
| 6249 | GNLY | 2.02 | $3.6×10^{-4}$ | 2.61 | 0.002 |
| 6250 | EIF2B3 | -0.28 | $3.6×10^{-4}$ | -0.32 | 0.001 |
| 6251 | ARC | 1.31 | $3.6×10^{-4}$ | 1.36 | 0.003 |
| 6252 | IL12B | 2.10 | $3.6×10^{-4}$ | 2.05 | 0.032 |
| 6253 | FBXL19-AS1 | -1.11 | $3.6×10^{-4}$ | -0.80 | 0.002 |
| 6254 | SNORA33 | 1.86 | $3.6×10^{-4}$ | 2.36 | 0.003 |
| 6255 | ENSG00000278514.1 | 1.86 | $3.6×10^{-4}$ | 1.64 | 0.025 |
| 6256 | CASD1 | -0.63 | $3.6×10^{-4}$ | -0.90 | $3.1×10^{-4}$ |
| 6257 | ENSG00000288684.1 | -1.08 | $3.6×10^{-4}$ | -0.62 | 0.267 |
| 6258 | RCN1 | 0.40 | $3.6×10^{-4}$ | 0.41 | $3.7×10^{-4}$ |
| 6259 | SMDT1 | 0.49 | $3.6×10^{-4}$ | 0.42 | $5.7×10^{-4}$ |
| 6260 | APAF1 | -0.60 | $3.7×10^{-4}$ | -0.93 | $3.7×10^{-5}$ |
| 6261 | TNFRSF19 | -0.59 | $3.7×10^{-4}$ | -0.80 | $4.7×10^{-6}$ |
| 6262 | GRAPL | 1.88 | $3.7×10^{-4}$ | 2.32 | 0.011 |
| 6263 | DAGLA | 0.71 | $3.7×10^{-4}$ | 0.44 | $3.0×10^{-4}$ |
| 6264 | UBQLN2 | 0.35 | $3.7×10^{-4}$ | 0.45 | $1.5×10^{-4}$ |
| 6265 | C14ORF178 | 1.91 | $3.7×10^{-4}$ | 1.91 | 0.019 |
| 6266 | DTX2 | -0.69 | $3.7×10^{-4}$ | -0.61 | $1.1×10^{-4}$ |
| 6267 | LINC02547 | 2.29 | $3.7×10^{-4}$ | 3.62 | $1.2×10^{-4}$ |
| 6268 | RAP2CP1 | 1.99 | $3.7×10^{-4}$ | 2.96 | $1.1×10^{-4}$ |
| 6269 | PPP1R15B | 0.84 | $3.7×10^{-4}$ | 1.31 | $2.0×10^{-8}$ |
| 6270 | NEXN | -1.28 | $3.7×10^{-4}$ | -0.96 | $2.9×10^{-5}$ |
| 6271 | ATG12 | 0.33 | $3.7×10^{-4}$ | 0.53 | $2.7×10^{-5}$ |
| 6272 | ENSG00000276791.1 | 1.02 | $3.8×10^{-4}$ | 0.77 | 0.011 |
| 6273 | ST20-AS1 | 1.11 | $3.8×10^{-4}$ | 0.42 | 0.007 |
| 6274 | DIP2C | -0.49 | $3.8×10^{-4}$ | -0.67 | $2.2×10^{-4}$ |
| 6275 | CAMK2A | 1.46 | $3.8×10^{-4}$ | 0.39 | 0.043 |
| 6276 | FIZ1 | 0.38 | $3.8×10^{-4}$ | 0.31 | 0.023 |
| 6277 | ENSG00000260643.2 | 0.79 | $3.8×10^{-4}$ | 0.97 | $5.5×10^{-5}$ |
| 6278 | KIRREL3 | -0.84 | $3.8×10^{-4}$ | -0.62 | 0.002 |
| 6279 | EXOSC1 | 0.31 | $3.8×10^{-4}$ | 0.24 | 0.025 |
| 6280 | FAM156B | 1.31 | $3.8×10^{-4}$ | 1.27 | $4.3×10^{-4}$ |
| 6281 | RN7SL809P | 1.94 | $3.8×10^{-4}$ | 2.32 | 0.01 |
| 6282 | NRIP1 | -1.15 | $3.8×10^{-4}$ | -0.47 | 0.002 |
| 6283 | ENSG00000235994.4 | 2.15 | $3.8×10^{-4}$ | 2.84 | 0.001 |
| 6284 | AMPH | -0.99 | $3.8×10^{-4}$ | -0.95 | $2.5×10^{-4}$ |
| 6285 | ENSG00000273212.1 | 1.74 | $3.8×10^{-4}$ | 2.29 | 0.002 |
| 6286 | TUBGCP5 | -0.80 | $3.8×10^{-4}$ | -1.09 | $2.9×10^{-5}$ |
| 6287 | BRAP | -0.61 | $3.8×10^{-4}$ | -0.31 | 0.01 |
| 6288 | NECAP2 | -0.72 | $3.8×10^{-4}$ | -0.38 | $5.0×10^{-4}$ |
| 6289 | LINC02028 | 1.92 | $3.9×10^{-4}$ | 1.58 | 0.065 |
| 6290 | ADNP2 | -0.90 | $3.9×10^{-4}$ | -0.51 | $8.6×10^{-4}$ |
| 6291 | HELQ | -0.64 | $3.9×10^{-4}$ | -0.37 | 0.007 |
| 6292 | ENSG00000260460.1 | 1.89 | $3.9×10^{-4}$ | 1.70 | 0.039 |
| 6293 | FPR1 | 0.93 | $3.9×10^{-4}$ | 1.16 | 0.003 |
| 6294 | NCAPH | -0.79 | $3.9×10^{-4}$ | -1.16 | $7.3×10^{-6}$ |
| 6295 | FZD4-DT | -1.55 | $3.9×10^{-4}$ | -1.14 | 0.08 |
| 6296 | FBXO33 | -0.48 | $3.9×10^{-4}$ | -0.36 | 0.002 |
| 6297 | SNORC | -1.19 | $3.9×10^{-4}$ | -0.63 | 0.122 |

| Rank | Gene identifier | Versus all log2FC | Versus all q value | Versus healthy log2FC | Versus healthy q value |
| --- | --- | --- | --- | --- | --- |
| 6298 | RPF1 | -0.42 | $3.9×10^{-4}$ | -0.47 | $5.4×10^{-5}$ |
| 6299 | MUC12 | 1.30 | $3.9×10^{-4}$ | 0.95 | 0.025 |
| 6300 | NEBL | -1.94 | $3.9×10^{-4}$ | -1.62 | 0.05 |
| 6301 | ACOT1 | 1.25 | $4.0×10^{-4}$ | 0.64 | $4.6×10^{-4}$ |
| 6302 | TMEM217 | 1.38 | $4.0×10^{-4}$ | 2.47 | $1.9×10^{-6}$ |
| 6303 | TTC23 | -0.89 | $4.0×10^{-4}$ | -0.92 | $9.0×10^{-6}$ |
| 6304 | KLHDC4 | -0.49 | $4.0×10^{-4}$ | -0.13 | 0.258 |
| 6305 | RTL10 | 0.82 | $4.0×10^{-4}$ | 0.40 | $3.7×10^{-4}$ |
| 6306 | POLL | 0.41 | $4.0×10^{-4}$ | 0.20 | 0.067 |
| 6307 | LEMD3 | -0.46 | $4.0×10^{-4}$ | -0.49 | $2.7×10^{-4}$ |
| 6308 | TAF6 | 0.38 | $4.0×10^{-4}$ | 0.14 | 0.115 |
| 6309 | ENSG00000258773.2 | 1.98 | $4.0×10^{-4}$ | 0.65 | 0.274 |
| 6310 | NDUFB11 | 0.38 | $4.0×10^{-4}$ | 0.25 | 0.036 |
| 6311 | TNFRSF1A | -0.76 | $4.0×10^{-4}$ | -0.74 | $3.9×10^{-5}$ |
| 6312 | DDB2 | 0.82 | $4.0×10^{-4}$ | 0.24 | 0.015 |
| 6313 | CCDC154 | 1.44 | $4.0×10^{-4}$ | 2.40 | $5.3×10^{-5}$ |
| 6314 | SLC29A1 | 0.79 | $4.0×10^{-4}$ | 0.20 | 0.122 |
| 6315 | FHOD3 | -0.66 | $4.0×10^{-4}$ | -0.72 | $8.3×10^{-4}$ |
| 6316 | ENSG00000256915.2 | 1.64 | $4.0×10^{-4}$ | 2.13 | 0.005 |
| 6317 | ITGB2-AS1 | 2.13 | $4.0×10^{-4}$ | 3.19 | $2.3×10^{-5}$ |
| 6318 | ENSG00000223486.1 | 1.49 | $4.0×10^{-4}$ | 2.11 | 0.009 |
| 6319 | SKA1 | -0.85 | $4.0×10^{-4}$ | -1.33 | $2.5×10^{-5}$ |
| 6320 | MAGOH | 0.39 | $4.0×10^{-4}$ | 0.65 | $2.1×10^{-4}$ |
| 6321 | TSPYL2 | 1.04 | $4.0×10^{-4}$ | 1.28 | $1.4×10^{-5}$ |
| 6322 | HOXD1 | 1.78 | $4.0×10^{-4}$ | 3.06 | $1.4×10^{-4}$ |
| 6323 | PALM2AKAP2 | -1.24 | $4.0×10^{-4}$ | -0.61 | $9.5×10^{-5}$ |
| 6324 | ENSG00000251468.2 | 1.89 | $4.1×10^{-4}$ | 3.06 | $1.1×10^{-5}$ |
| 6325 | ENSG00000275494.1 | 0.71 | $4.1×10^{-4}$ | 0.82 | 0.01 |
| 6326 | PSMC2 | -0.31 | $4.1×10^{-4}$ | -0.34 | $7.0×10^{-5}$ |
| 6327 | VPS53 | -0.40 | $4.1×10^{-4}$ | -0.55 | $6.1×10^{-4}$ |
| 6328 | NPIPB3 | -0.83 | $4.1×10^{-4}$ | -0.28 | 0.076 |
| 6329 | OXLD1 | 0.36 | $4.1×10^{-4}$ | 0.25 | 0.063 |
| 6330 | ENSG00000253865.1 | 2.00 | $4.1×10^{-4}$ | 3.05 | $1.7×10^{-4}$ |
| 6331 | LINC00491 | 1.55 | $4.1×10^{-4}$ | 0.53 | 0.202 |
| 6332 | ENSG00000228039.3 | 2.17 | $4.1×10^{-4}$ | 2.44 | 0.008 |
| 6333 | IPO11 | -0.41 | $4.1×10^{-4}$ | -0.59 | $6.1×10^{-5}$ |
| 6334 | DOP1A | -1.39 | $4.1×10^{-4}$ | -1.15 | $6.4×10^{-5}$ |
| 6335 | PLD1 | -1.08 | $4.2×10^{-4}$ | -1.12 | 0.005 |
| 6336 | JARID2 | -1.20 | $4.2×10^{-4}$ | -0.71 | $6.3×10^{-5}$ |
| 6337 | LGI4 | 1.81 | $4.2×10^{-4}$ | 2.88 | $3.0×10^{-4}$ |
| 6338 | C1QL4 | 2.05 | $4.2×10^{-4}$ | 1.32 | 0.113 |
| 6339 | METTL25B | 0.33 | $4.2×10^{-4}$ | 0.50 | $6.3×10^{-4}$ |
| 6340 | MCM3 | -0.63 | $4.2×10^{-4}$ | -0.99 | $1.6×10^{-6}$ |
| 6341 | ENSG00000276851.1 | 1.77 | $4.2×10^{-4}$ | 1.70 | 0.011 |
| 6342 | MON1B | 0.45 | $4.2×10^{-4}$ | 0.49 | $8.8×10^{-6}$ |
| 6343 | P2RX5-TAX1BP3 | 1.45 | $4.2×10^{-4}$ | 2.23 | $1.2×10^{-4}$ |
| 6344 | NPIPA5 | -0.68 | $4.2×10^{-4}$ | -0.20 | 0.253 |
| 6345 | ENSG00000289260.1 | 0.84 | $4.2×10^{-4}$ | 1.20 | $2.9×10^{-4}$ |
| 6346 | TXNL4A | 0.55 | $4.2×10^{-4}$ | 0.23 | 0.062 |
| 6347 | PKD1P5 | -0.93 | $4.2×10^{-4}$ | -0.41 | 0.045 |

| Rank | Gene identifier | Versus all log2FC | Versus all q value | Versus healthy log2FC | Versus healthy q value |
|---|---|---|---|---|---|
| 6348 | GTF2H2B | -0.47 | $4.2×10^{-4}$ | -0.53 | 0.033 |
| 6349 | MTCH1 | 0.29 | $4.2×10^{-4}$ | 0.41 | $2.3×10^{-4}$ |
| 6350 | NBPF26 | -0.66 | $4.2×10^{-4}$ | -0.32 | 0.011 |
| 6351 | TLE4 | -1.10 | $4.2×10^{-4}$ | -0.67 | $6.8×10^{-6}$ |
| 6352 | LARP4 | -0.69 | $4.2×10^{-4}$ | -0.34 | 0.046 |
| 6353 | TBX15 | -0.95 | $4.2×10^{-4}$ | -0.37 | $4.4×10^{-4}$ |
| 6354 | AOC3 | 1.43 | $4.3×10^{-4}$ | 2.64 | 0.001 |
| 6355 | FKBP7 | 0.69 | $4.3×10^{-4}$ | 0.31 | 0.007 |
| 6356 | TDRD12 | -1.59 | $4.3×10^{-4}$ | -1.40 | 0.034 |
| 6357 | ENSG00000272822.2 | 1.71 | $4.3×10^{-4}$ | 2.66 | 0.002 |
| 6358 | MECOM | 0.88 | $4.3×10^{-4}$ | 1.36 | $4.0×10^{-6}$ |
| 6359 | LINC02481 | 1.89 | $4.3×10^{-4}$ | 2.85 | $3.6×10^{-4}$ |
| 6360 | ENSG00000278881.2 | 1.71 | $4.3×10^{-4}$ | 1.93 | 0.036 |
| 6361 | ENSG00000260882.1 | 2.06 | $4.3×10^{-4}$ | 2.96 | $9.6×10^{-4}$ |
| 6362 | C1ORF52 | 0.61 | $4.3×10^{-4}$ | 0.95 | $5.3×10^{-6}$ |
| 6363 | CLHC1 | -0.66 | $4.3×10^{-4}$ | -0.67 | 0.02 |
| 6364 | ENSG00000235978.7 | 2.15 | $4.3×10^{-4}$ | 2.88 | 0.001 |
| 6365 | CD27-AS1 | 0.77 | $4.3×10^{-4}$ | 0.53 | $2.5×10^{-5}$ |
| 6366 | ENSG00000234378.1 | 1.44 | $4.3×10^{-4}$ | 1.82 | 0.007 |
| 6367 | UXT-AS1 | 1.23 | $4.3×10^{-4}$ | 1.39 | $9.1×10^{-5}$ |
| 6368 | DOCK11 | -1.16 | $4.4×10^{-4}$ | -1.57 | $9.0×10^{-6}$ |
| 6369 | ENSG00000272444.1 | 1.58 | $4.4×10^{-4}$ | 1.97 | 0.003 |
| 6370 | MFSD13A | 0.90 | $4.4×10^{-4}$ | 0.16 | 0.407 |
| 6371 | FAM27E3 | 1.43 | $4.4×10^{-4}$ | 1.43 | 0.003 |
| 6372 | NUP35 | -1.11 | $4.4×10^{-4}$ | -1.00 | $3.1×10^{-5}$ |
| 6373 | ENSG00000287133.1 | 1.93 | $4.4×10^{-4}$ | 1.88 | 0.027 |
| 6374 | ENSG00000288833.1 | 1.15 | $4.4×10^{-4}$ | 1.13 | 0.009 |
| 6375 | MORC3 | -0.59 | $4.4×10^{-4}$ | -0.36 | $9.1×10^{-4}$ |
| 6376 | C12ORF56 | -0.97 | $4.4×10^{-4}$ | -1.00 | $5.0×10^{-4}$ |
| 6377 | TRNP1 | 0.56 | $4.4×10^{-4}$ | 0.49 | 0.015 |
| 6378 | SEC14L1 | -0.43 | $4.4×10^{-4}$ | -0.61 | $9.9×10^{-5}$ |
| 6379 | SUB1 | -0.32 | $4.4×10^{-4}$ | -0.31 | 0.002 |
| 6380 | ENSG00000251161.4 | 1.97 | $4.4×10^{-4}$ | 1.58 | 0.046 |
| 6381 | CHIC2 | -1.43 | $4.4×10^{-4}$ | -0.89 | $1.1×10^{-5}$ |
| 6382 | ENSG00000227838.1 | 2.27 | $4.4×10^{-4}$ | 3.33 | $4.4×10^{-4}$ |
| 6383 | PCIF1 | -0.51 | $4.4×10^{-4}$ | -0.66 | $4.7×10^{-6}$ |
| 6384 | LRRC25 | 2.07 | $4.5×10^{-4}$ | 2.75 | 0.002 |
| 6385 | PTS | 0.58 | $4.5×10^{-4}$ | 0.62 | $2.2×10^{-5}$ |
| 6386 | CDRT1 | -1.01 | $4.5×10^{-4}$ | -1.06 | 0.002 |
| 6387 | P2RX6P | 2.17 | $4.5×10^{-4}$ | 2.64 | 0.001 |
| 6388 | ENSG00000279539.1 | 1.35 | $4.5×10^{-4}$ | 1.34 | 0.035 |
| 6389 | SERINC2 | 0.43 | $4.5×10^{-4}$ | 0.11 | 0.443 |
| 6390 | DACT3 | 1.00 | $4.5×10^{-4}$ | 0.43 | $1.5×10^{-4}$ |
| 6391 | TRAPPC13 | -0.44 | $4.5×10^{-4}$ | -0.32 | 0.003 |
| 6392 | REPIN1-AS1 | 2.06 | $4.5×10^{-4}$ | 2.01 | 0.032 |
| 6393 | CALHM4 | 2.19 | $4.5×10^{-4}$ | 1.98 | 0.024 |
| 6394 | CTTN-DT | 1.36 | $4.5×10^{-4}$ | 0.87 | 0.157 |
| 6395 | ENSG00000276724.1 | 0.89 | $4.5×10^{-4}$ | 0.65 | 0.055 |
| 6396 | LRRC37B | -0.49 | $4.6×10^{-4}$ | -0.61 | $1.5×10^{-4}$ |
| 6397 | ENSG00000287265.1 | 1.44 | $4.6×10^{-4}$ | 2.15 | 0.006 |

| Rank | Gene identifier | Versus all log2FC | Versus all q value | Versus healthy log2FC | Versus healthy q value |
| --- | --- | --- | --- | --- | --- |
| 6398 | TRPV1 | -0.65 | $4.6×10^{-4}$ | -0.49 | 0.024 |
| 6399 | XIAP | -0.70 | $4.6×10^{-4}$ | -0.35 | $5.4×10^{-4}$ |
| 6400 | TXLNG | -0.65 | $4.6×10^{-4}$ | -0.27 | 0.019 |
| 6401 | ZNF826P | -0.46 | $4.6×10^{-4}$ | -0.38 | 0.034 |
| 6402 | LAMB3 | 0.55 | $4.6×10^{-4}$ | 0.36 | 0.006 |
| 6403 | NDUFA7 | 0.39 | $4.6×10^{-4}$ | 0.46 | 0.006 |
| 6404 | ADGRL1 | 0.99 | $4.6×10^{-4}$ | 0.44 | 0.011 |
| 6405 | ENSG00000272892.1 | 1.84 | $4.6×10^{-4}$ | 2.06 | 0.004 |
| 6406 | CTPS2 | -1.10 | $4.6×10^{-4}$ | -1.56 | $6.6×10^{-6}$ |
| 6407 | ZNF32-AS2 | 1.95 | $4.6×10^{-4}$ | 1.92 | 0.026 |
| 6408 | MAMDC4 | -0.66 | $4.6×10^{-4}$ | -0.43 | 0.024 |
| 6409 | LINC01637 | 0.95 | $4.6×10^{-4}$ | 1.06 | 0.008 |
| 6410 | LINC00517 | 1.40 | $4.6×10^{-4}$ | 0.16 | 0.509 |
| 6411 | C20ORF96 | 0.48 | $4.6×10^{-4}$ | 0.25 | 0.084 |
| 6412 | ENSG00000233393.2 | 2.05 | $4.7×10^{-4}$ | 3.14 | $1.4×10^{-5}$ |
| 6413 | LDLRAP1 | 0.77 | $4.7×10^{-4}$ | 0.31 | 0.002 |
| 6414 | TOB2 | -0.34 | $4.7×10^{-4}$ | -0.22 | 0.033 |
| 6415 | TTC16 | 1.91 | $4.7×10^{-4}$ | 1.43 | 0.057 |
| 6416 | ENSG00000280424.1 | 1.77 | $4.7×10^{-4}$ | 2.10 | 0.017 |
| 6417 | ARL2BP | 0.76 | $4.7×10^{-4}$ | 0.12 | 0.138 |
| 6418 | PCBD1 | 0.53 | $4.7×10^{-4}$ | 0.17 | 0.113 |
| 6419 | DCP1A | -1.41 | $4.7×10^{-4}$ | -0.49 | $5.6×10^{-5}$ |
| 6420 | TBC1D4 | -0.86 | $4.7×10^{-4}$ | -1.08 | $1.9×10^{-5}$ |
| 6421 | NENF | 0.41 | $4.7×10^{-4}$ | 0.47 | $4.9×10^{-4}$ |
| 6422 | GRAP | 2.04 | $4.7×10^{-4}$ | 1.90 | 0.039 |
| 6423 | IGIP | 0.45 | $4.8×10^{-4}$ | 0.19 | 0.08 |
| 6424 | ZSWIM3 | 0.61 | $4.8×10^{-4}$ | 0.52 | $2.0×10^{-4}$ |
| 6425 | ENSG00000230882.1 | 1.77 | $4.8×10^{-4}$ | 2.31 | 0.001 |
| 6426 | ZNF69 | -0.67 | $4.8×10^{-4}$ | -0.81 | 0.006 |
| 6427 | ENSG00000284128.1 | 2.02 | $4.8×10^{-4}$ | 1.49 | 0.049 |
| 6428 | ENSG00000173366.11 | 2.53 | $4.8×10^{-4}$ | 1.87 | 0.286 |
| 6429 | ARL6IP4 | 0.36 | $4.8×10^{-4}$ | 0.21 | 0.032 |
| 6430 | OSTM1 | 0.87 | $4.8×10^{-4}$ | 1.17 | $9.8×10^{-7}$ |
| 6431 | ENSG00000286281.1 | 2.33 | $4.8×10^{-4}$ | 2.96 | $3.3×10^{-4}$ |
| 6432 | ENSG00000260122.1 | 1.85 | $4.8×10^{-4}$ | 2.56 | $3.2×10^{-4}$ |
| 6433 | TMEM87A | -0.74 | $4.8×10^{-4}$ | -0.40 | $6.7×10^{-5}$ |
| 6434 | ZNF765 | -0.61 | $4.8×10^{-4}$ | -0.29 | 0.059 |
| 6435 | KIF26A | -1.68 | $4.8×10^{-4}$ | -2.68 | $2.5×10^{-7}$ |
| 6436 | ENSG00000259802.1 | 1.06 | $4.8×10^{-4}$ | 0.55 | 0.217 |
| 6437 | PRICKLE2 | -0.65 | $4.8×10^{-4}$ | -0.82 | $7.9×10^{-6}$ |
| 6438 | KLF11 | 0.57 | $4.8×10^{-4}$ | 0.80 | $2.0×10^{-5}$ |
| 6439 | ZFP36 | -0.98 | $4.8×10^{-4}$ | -0.56 | $1.1×10^{-4}$ |
| 6440 | BLOC1S3 | -0.94 | $4.8×10^{-4}$ | -0.44 | $1.4×10^{-4}$ |
| 6441 | ENSG00000283849.1 | 1.94 | $4.8×10^{-4}$ | 1.99 | 0.008 |
| 6442 | MTX1 | 0.31 | $4.8×10^{-4}$ | 0.15 | 0.18 |
| 6443 | PGAM1P7 | -1.86 | $4.9×10^{-4}$ | -0.95 | 0.247 |
| 6444 | ENSG00000259711.1 | 1.80 | $4.9×10^{-4}$ | 2.07 | 0.033 |
| 6445 | ANK2 | -0.69 | $4.9×10^{-4}$ | -1.01 | $2.2×10^{-4}$ |
| 6446 | ENSG00000273084.1 | 1.35 | $4.9×10^{-4}$ | 1.06 | 0.009 |
| 6447 | ENSG00000272604.1 | -0.69 | $4.9×10^{-4}$ | -0.73 | 0.003 |

| Rank | Gene identifier | Versus all log2FC | Versus all q value | Versus healthy log2FC | Versus healthy q value |
| --- | --- | --- | --- | --- | --- |
| 6448 | GAP43 | 1.36 | $4.9×10^{-4}$ | 1.84 | $1.4×10^{-4}$ |
| 6449 | UBE2T | 0.73 | $4.9×10^{-4}$ | 0.12 | 0.477 |
| 6450 | APLP1 | 0.68 | $4.9×10^{-4}$ | 0.64 | $1.9×10^{-4}$ |
| 6451 | NETO2 | 0.84 | $4.9×10^{-4}$ | 0.68 | $1.2×10^{-4}$ |
| 6452 | STK4-AS1 | 1.56 | $4.9×10^{-4}$ | 1.84 | 0.023 |
| 6453 | MRE11 | -0.49 | $4.9×10^{-4}$ | -0.60 | $7.0×10^{-5}$ |
| 6454 | NUP188 | -0.42 | $4.9×10^{-4}$ | -0.36 | $2.9×10^{-4}$ |
| 6455 | LINC01579 | 1.09 | $4.9×10^{-4}$ | 0.82 | 0.014 |
| 6456 | QTRT1 | 0.51 | $4.9×10^{-4}$ | 0.23 | 0.055 |
| 6457 | KLHL25 | 0.61 | $4.9×10^{-4}$ | 0.71 | 0.002 |
| 6458 | ARF1 | -0.29 | $5.0×10^{-4}$ | -0.22 | $8.4×10^{-5}$ |
| 6459 | CAPN3 | -1.85 | $5.0×10^{-4}$ | -0.99 | $5.0×10^{-5}$ |
| 6460 | NEK9 | -0.30 | $5.0×10^{-4}$ | -0.41 | $3.8×10^{-4}$ |
| 6461 | SPTLC2 | -1.12 | $5.0×10^{-4}$ | -1.01 | $3.2×10^{-5}$ |
| 6462 | TMDD1 | 1.09 | $5.0×10^{-4}$ | 1.97 | $7.9×10^{-4}$ |
| 6463 | FNBP4 | -0.54 | $5.0×10^{-4}$ | -0.09 | 0.529 |
| 6464 | KIAA0895 | 0.67 | $5.0×10^{-4}$ | 0.46 | 0.01 |
| 6465 | ZNF250 | 0.46 | $5.0×10^{-4}$ | 0.27 | 0.028 |
| 6466 | ZNF211 | 0.38 | $5.0×10^{-4}$ | 0.36 | 0.002 |
| 6467 | MYL6B | 0.52 | $5.0×10^{-4}$ | 0.35 | $7.1×10^{-4}$ |
| 6468 | ANKRD24 | 1.02 | $5.0×10^{-4}$ | 0.62 | 0.055 |
| 6469 | GYPE | -0.66 | $5.0×10^{-4}$ | -1.08 | $4.3×10^{-5}$ |
| 6470 | PHF2 | -0.53 | $5.0×10^{-4}$ | -0.68 | $3.1×10^{-5}$ |
| 6471 | ENSG00000276445.1 | 1.90 | $5.1×10^{-4}$ | 1.59 | 0.052 |
| 6472 | CLDN6 | 2.33 | $5.1×10^{-4}$ | 2.28 | 0.025 |
| 6473 | MST1L | 1.50 | $5.1×10^{-4}$ | 1.09 | 0.025 |
| 6474 | AGAP1-IT1 | 1.77 | $5.1×10^{-4}$ | 2.57 | 0.002 |
| 6475 | PIGU | -0.35 | $5.1×10^{-4}$ | -0.48 | $3.4×10^{-4}$ |
| 6476 | BMP8A | 0.86 | $5.1×10^{-4}$ | 1.21 | $8.8×10^{-4}$ |
| 6477 | CHORDC1 | -0.84 | $5.2×10^{-4}$ | -0.55 | $6.0×10^{-4}$ |
| 6478 | EML3 | 0.56 | $5.2×10^{-4}$ | 0.31 | $9.5×10^{-4}$ |
| 6479 | FCHO2-DT | 1.63 | $5.2×10^{-4}$ | 2.29 | 0.005 |
| 6480 | ALDH1A2 | -0.89 | $5.2×10^{-4}$ | -0.98 | 0.001 |
| 6481 | CHRNA5 | 0.77 | $5.2×10^{-4}$ | 1.08 | $4.4×10^{-4}$ |
| 6482 | CDK11A | 0.33 | $5.2×10^{-4}$ | 0.43 | $6.1×10^{-4}$ |
| 6483 | ENSG00000253730.1 | 1.86 | $5.2×10^{-4}$ | 2.68 | 0.001 |
| 6484 | BUD13 | 0.48 | $5.2×10^{-4}$ | 0.46 | $2.9×10^{-4}$ |
| 6485 | HMGCS1 | -0.99 | $5.2×10^{-4}$ | -1.61 | $1.5×10^{-5}$ |
| 6486 | ELL | -0.71 | $5.2×10^{-4}$ | -0.23 | 0.028 |
| 6487 | ADGRG1 | 0.92 | $5.2×10^{-4}$ | 0.99 | $1.2×10^{-4}$ |
| 6488 | TSSK4 | 2.08 | $5.2×10^{-4}$ | 2.44 | 0.006 |
| 6489 | CNN1 | 1.46 | $5.2×10^{-4}$ | 1.82 | $2.0×10^{-4}$ |
| 6490 | FRAS1 | -1.42 | $5.3×10^{-4}$ | -0.75 | 0.003 |
| 6491 | UBOX5 | -0.41 | $5.3×10^{-4}$ | -0.31 | 0.006 |
| 6492 | ENSG00000231449.1 | 1.90 | $5.3×10^{-4}$ | 2.00 | 0.022 |
| 6493 | ENSG00000241520.1 | 1.89 | $5.3×10^{-4}$ | 1.15 | 0.165 |
| 6494 | CLEC18B | 2.28 | $5.3×10^{-4}$ | 4.42 | $2.5×10^{-5}$ |
| 6495 | ENSG00000230715.3 | -1.46 | $5.3×10^{-4}$ | -0.45 | 0.474 |
| 6496 | ENSG00000268189.2 | 1.45 | $5.3×10^{-4}$ | 2.50 | 0.001 |
| 6497 | ALG1 | 0.39 | $5.3×10^{-4}$ | 0.23 | 0.05 |

| Rank | Gene identifier | Versus all log2FC | Versus all q value | Versus healthy log2FC | Versus healthy q value |
| --- | --- | --- | --- | --- | --- |
| 6498 | AMFR | 0.24 | $5.3×10^{-4}$ | 0.26 | $5.0×10^{-4}$ |
| 6499 | ENSG00000278654.1 | -1.73 | $5.3×10^{-4}$ | -1.29 | 0.126 |
| 6500 | GMDS-DT | -0.72 | $5.3×10^{-4}$ | -0.99 | $5.2×10^{-5}$ |
| 6501 | RBFADN | 1.47 | $5.3×10^{-4}$ | 1.46 | 0.005 |
| 6502 | CGGBP1 | 0.29 | $5.3×10^{-4}$ | 0.34 | $2.6×10^{-4}$ |
| 6503 | ZCCHC14 | -1.00 | $5.3×10^{-4}$ | -1.29 | $3.1×10^{-5}$ |
| 6504 | C8ORF33 | 0.62 | $5.3×10^{-4}$ | 0.64 | $3.4×10^{-5}$ |
| 6505 | NXNL1 | 1.53 | $5.3×10^{-4}$ | 1.56 | 0.039 |
| 6506 | TET2 | -1.16 | $5.3×10^{-4}$ | -0.56 | 0.002 |
| 6507 | ENSG00000178107.2 | 1.39 | $5.3×10^{-4}$ | 1.66 | 0.058 |
| 6508 | SERPINC1 | 1.63 | $5.3×10^{-4}$ | 1.42 | 0.039 |
| 6509 | MFHAS1 | -0.71 | $5.4×10^{-4}$ | -0.42 | 0.002 |
| 6510 | SPATA4 | 2.12 | $5.4×10^{-4}$ | 2.22 | 0.002 |
| 6511 | ENSG00000267811.1 | 1.09 | $5.4×10^{-4}$ | 1.60 | 0.005 |
| 6512 | APRT | 0.42 | $5.4×10^{-4}$ | 0.15 | 0.279 |
| 6513 | RN7SL525P | 1.66 | $5.4×10^{-4}$ | 1.91 | 0.011 |
| 6514 | B4GALT1-AS1 | 0.67 | $5.4×10^{-4}$ | 0.54 | 0.059 |
| 6515 | TEX14 | 2.26 | $5.4×10^{-4}$ | 3.76 | $2.0×10^{-6}$ |
| 6516 | ANXA8 | 2.05 | $5.4×10^{-4}$ | 2.12 | 0.032 |
| 6517 | GACAT2 | 1.80 | $5.4×10^{-4}$ | 0.14 | 0.653 |
| 6518 | LCNL1 | 1.44 | $5.4×10^{-4}$ | 1.33 | $2.4×10^{-4}$ |
| 6519 | ZNF655 | -0.45 | $5.4×10^{-4}$ | -0.21 | 0.102 |
| 6520 | HPGD | 2.08 | $5.4×10^{-4}$ | 1.08 | 0.133 |
| 6521 | GATA2-AS1 | -0.85 | $5.4×10^{-4}$ | -0.91 | 0.002 |
| 6522 | ENSG00000273551.1 | 1.81 | $5.4×10^{-4}$ | 0.84 | 0.179 |
| 6523 | TBX3-AS1 | 1.81 | $5.4×10^{-4}$ | 2.51 | 0.002 |
| 6524 | C17ORF64 | 1.83 | $5.4×10^{-4}$ | 2.45 | 0.005 |
| 6525 | RNF32 | 1.01 | $5.4×10^{-4}$ | 0.32 | 0.315 |
| 6526 | ENSG00000235912.1 | 1.63 | $5.4×10^{-4}$ | 1.48 | 0.007 |
| 6527 | ENSG00000235358.2 | 1.71 | $5.5×10^{-4}$ | 1.70 | 0.013 |
| 6528 | SPTSSB | 2.11 | $5.5×10^{-4}$ | 0.89 | 0.193 |
| 6529 | BTF3 | 0.37 | $5.5×10^{-4}$ | 0.39 | $1.0×10^{-4}$ |
| 6530 | ENSG00000261773.1 | 1.90 | $5.5×10^{-4}$ | 1.92 | 0.021 |
| 6531 | SPRN | -1.24 | $5.5×10^{-4}$ | -1.41 | $2.6×10^{-5}$ |
| 6532 | SPTAN1 | -0.66 | $5.5×10^{-4}$ | -0.71 | $1.3×10^{-5}$ |
| 6533 | TRGV5 | 1.87 | $5.5×10^{-4}$ | 2.29 | 0.002 |
| 6534 | IVD | 0.34 | $5.5×10^{-4}$ | 0.22 | 0.002 |
| 6535 | GGA2 | -0.50 | $5.5×10^{-4}$ | -0.47 | 0.002 |
| 6536 | TEKT4P2 | -0.47 | $5.5×10^{-4}$ | -0.25 | 0.015 |
| 6537 | DHX35 | -0.40 | $5.5×10^{-4}$ | -0.51 | $7.0×10^{-4}$ |
| 6538 | DRP2 | 1.25 | $5.5×10^{-4}$ | 1.02 | 0.018 |
| 6539 | MIS12 | 0.71 | $5.5×10^{-4}$ | 1.04 | $1.7×10^{-6}$ |
| 6540 | PCBP4 | 1.03 | $5.5×10^{-4}$ | 0.39 | $1.2×10^{-4}$ |
| 6541 | TLE6 | 1.59 | $5.5×10^{-4}$ | 1.35 | 0.005 |
| 6542 | MFSD9 | 0.55 | $5.5×10^{-4}$ | 0.65 | $6.4×10^{-5}$ |
| 6543 | ENSG00000289074.1 | 1.28 | $5.5×10^{-4}$ | 0.44 | 0.262 |
| 6544 | POMZP3 | 0.44 | $5.5×10^{-4}$ | 0.60 | $5.1×10^{-4}$ |
| 6545 | TTF2 | -0.55 | $5.6×10^{-4}$ | -0.27 | 0.047 |
| 6546 | RPL37A | 0.41 | $5.6×10^{-4}$ | 0.40 | 0.001 |
| 6547 | PTPMT1 | 0.31 | $5.6×10^{-4}$ | 0.28 | 0.003 |

| Rank | Gene identifier | Versus all log2FC | Versus all q value | Versus healthy log2FC | Versus healthy q value |
| --- | --- | --- | --- | --- | --- |
| 6548 | TRAF5 | -0.64 | $5.6×10^{-4}$ | -0.57 | 0.005 |
| 6549 | CCDC9 | -0.40 | $5.6×10^{-4}$ | -0.22 | 0.017 |
| 6550 | DIRAS1 | 0.79 | $5.6×10^{-4}$ | 0.27 | 0.07 |
| 6551 | TMEM65 | -0.40 | $5.6×10^{-4}$ | -0.30 | 0.058 |
| 6552 | DAZAP2 | -0.33 | $5.6×10^{-4}$ | -0.19 | 0.009 |
| 6553 | LINC00445 | 2.02 | $5.6×10^{-4}$ | 2.79 | 0.004 |
| 6554 | LRRC37BP1 | -0.34 | $5.6×10^{-4}$ | -0.35 | 0.013 |
| 6555 | CARMAL | 1.85 | $5.6×10^{-4}$ | 1.74 | 0.045 |
| 6556 | PAN3-AS1 | 0.82 | $5.6×10^{-4}$ | 1.18 | 0.003 |
| 6557 | ENSG00000276951.1 | 1.61 | $5.6×10^{-4}$ | 1.95 | 0.039 |
| 6558 | LYRM7 | 0.92 | $5.6×10^{-4}$ | 0.23 | 0.015 |
| 6559 | SLC22A18AS | 0.98 | $5.7×10^{-4}$ | 1.08 | 0.014 |
| 6560 | SMIM11A | 0.91 | $5.7×10^{-4}$ | 0.32 | 0.063 |
| 6561 | ENSG00000254139.2 | 2.06 | $5.7×10^{-4}$ | 3.09 | $1.0×10^{-4}$ |
| 6562 | KLRG1 | -0.99 | $5.8×10^{-4}$ | -1.28 | $9.4×10^{-4}$ |
| 6563 | MTPN | 0.23 | $5.8×10^{-4}$ | 0.17 | 0.013 |
| 6564 | MDM4 | -0.57 | $5.8×10^{-4}$ | -0.21 | 0.234 |
| 6565 | MARK4 | -0.40 | $5.8×10^{-4}$ | -0.25 | 0.022 |
| 6566 | CDC16 | -0.53 | $5.8×10^{-4}$ | -0.87 | $6.4×10^{-7}$ |
| 6567 | ENSG00000283809.1 | 2.30 | $5.8×10^{-4}$ | 1.42 | 0.008 |
| 6568 | KRT10-AS1 | 0.68 | $5.8×10^{-4}$ | 0.38 | 0.012 |
| 6569 | GPS2 | 0.38 | $5.8×10^{-4}$ | 0.30 | 0.003 |
| 6570 | SMC1A | -0.41 | $5.9×10^{-4}$ | -0.54 | $1.6×10^{-4}$ |
| 6571 | PKD1P4 | -0.67 | $5.9×10^{-4}$ | -0.15 | 0.332 |
| 6572 | NDUFB9 | 0.36 | $5.9×10^{-4}$ | 0.31 | 0.009 |
| 6573 | ARHGAP26 | -0.82 | $5.9×10^{-4}$ | -0.72 | $2.9×10^{-4}$ |
| 6574 | C1ORF198 | -0.90 | $5.9×10^{-4}$ | -0.70 | $6.7×10^{-5}$ |
| 6575 | LINC00390 | 2.14 | $5.9×10^{-4}$ | 2.08 | 0.031 |
| 6576 | ITGB2 | 1.30 | $5.9×10^{-4}$ | 0.96 | 0.006 |
| 6577 | COG7 | -0.48 | $5.9×10^{-4}$ | -0.63 | $7.5×10^{-5}$ |
| 6578 | ENSG00000275720.1 | 2.01 | $5.9×10^{-4}$ | 2.75 | 0.004 |
| 6579 | SMC2-DT | 1.94 | $6.0×10^{-4}$ | 2.27 | 0.012 |
| 6580 | ENSG00000244310.2 | 1.79 | $6.0×10^{-4}$ | 1.74 | 0.039 |
| 6581 | ENSG00000272735.1 | 1.90 | $6.0×10^{-4}$ | 1.52 | 0.057 |
| 6582 | CACNB4 | -2.14 | $6.0×10^{-4}$ | -1.15 | 0.212 |
| 6583 | MASTL | -1.54 | $6.0×10^{-4}$ | -0.94 | $6.3×10^{-6}$ |
| 6584 | MAFA | 2.29 | $6.0×10^{-4}$ | 3.16 | $9.2×10^{-5}$ |
| 6585 | LIPG | 1.51 | $6.0×10^{-4}$ | 2.29 | $5.4×10^{-4}$ |
| 6586 | ZBTB4 | -0.43 | $6.0×10^{-4}$ | -0.47 | 0.002 |
| 6587 | PRH1 | -0.79 | $6.0×10^{-4}$ | -0.85 | 0.008 |
| 6588 | PARP4P2 | -1.21 | $6.0×10^{-4}$ | -0.73 | 0.031 |
| 6589 | SH3KBP1 | -0.80 | $6.0×10^{-4}$ | -0.30 | 0.003 |
| 6590 | ENSG00000267939.1 | 1.87 | $6.0×10^{-4}$ | 2.88 | $1.8×10^{-4}$ |
| 6591 | ENSG00000242396.2 | 1.78 | $6.0×10^{-4}$ | 1.52 | 0.015 |
| 6592 | ERCC8 | -0.36 | $6.0×10^{-4}$ | -0.55 | $1.6×10^{-4}$ |
| 6593 | ENSG00000226007.3 | 2.32 | $6.0×10^{-4}$ | 1.24 | 0.195 |
| 6594 | ENSG00000124333.16 | -0.32 | $6.0×10^{-4}$ | -0.44 | $1.1×10^{-4}$ |
| 6595 | ZNF718 | -0.76 | $6.0×10^{-4}$ | -0.81 | $6.6×10^{-4}$ |
| 6596 | OR2S1P | 1.03 | $6.1×10^{-4}$ | 0.72 | 0.057 |
| 6597 | ZFYVE9 | -0.48 | $6.1×10^{-4}$ | -0.71 | $3.1×10^{-4}$ |

| Rank | Gene identifier | Versus all log2FC | Versus all q value | Versus healthy log2FC | Versus healthy q value |
| --- | --- | --- | --- | --- | --- |
| 6598 | ENSG00000254531.2 | 0.51 | $6.1×10^{-4}$ | 0.56 | 0.002 |
| 6599 | ENSG00000197976.12 | 0.46 | $6.1×10^{-4}$ | 0.81 | $9.9×10^{-6}$ |
| 6600 | RGL1 | -1.18 | $6.1×10^{-4}$ | -0.71 | $1.6×10^{-5}$ |
| 6601 | SPAG9 | -1.01 | $6.1×10^{-4}$ | -0.44 | 0.001 |
| 6602 | NONO | -0.44 | $6.1×10^{-4}$ | -0.59 | $1.2×10^{-6}$ |
| 6603 | STX7 | -0.35 | $6.1×10^{-4}$ | -0.51 | $4.0×10^{-4}$ |
| 6604 | H3C9P | 1.66 | $6.1×10^{-4}$ | 2.02 | $9.8×10^{-4}$ |
| 6605 | SOCS3 | -0.67 | $6.1×10^{-4}$ | -0.17 | 0.341 |
| 6606 | DLGAP5 | -0.85 | $6.1×10^{-4}$ | -1.19 | $1.7×10^{-6}$ |
| 6607 | TM9SF4 | -0.48 | $6.1×10^{-4}$ | -0.27 | $1.8×10^{-4}$ |
| 6608 | TMEM273 | 2.52 | $6.1×10^{-4}$ | 3.27 | 0.004 |
| 6609 | ACTG1P25 | 1.55 | $6.1×10^{-4}$ | 1.88 | 0.01 |
| 6610 | ICAM3 | 0.72 | $6.2×10^{-4}$ | 0.06 | 0.756 |
| 6611 | MRPS10 | 0.38 | $6.2×10^{-4}$ | 0.33 | $9.8×10^{-5}$ |
| 6612 | FAH | 0.63 | $6.2×10^{-4}$ | 0.19 | 0.06 |
| 6613 | LPIN2 | -0.51 | $6.2×10^{-4}$ | -0.25 | 0.022 |
| 6614 | ENSG00000224046.3 | 1.30 | $6.2×10^{-4}$ | 1.89 | 0.004 |
| 6615 | ENSG00000289030.1 | 2.06 | $6.2×10^{-4}$ | 3.06 | $2.0×10^{-4}$ |
| 6616 | CHMP4A | -0.31 | $6.2×10^{-4}$ | -0.44 | $1.1×10^{-4}$ |
| 6617 | OLA1 | -0.37 | $6.2×10^{-4}$ | -0.62 | $1.8×10^{-5}$ |
| 6618 | CEP83-DT | 1.81 | $6.2×10^{-4}$ | 1.09 | 0.205 |
| 6619 | ELAC1 | 0.37 | $6.2×10^{-4}$ | 0.20 | 0.161 |
| 6620 | MFAP3 | 0.38 | $6.2×10^{-4}$ | 0.56 | $1.8×10^{-6}$ |
| 6621 | CTRL | 1.96 | $6.2×10^{-4}$ | 3.13 | $5.2×10^{-4}$ |
| 6622 | PORCN | 0.39 | $6.2×10^{-4}$ | 0.17 | 0.088 |
| 6623 | EEA1 | -0.87 | $6.2×10^{-4}$ | -1.38 | $1.5×10^{-5}$ |
| 6624 | ENSG00000289378.1 | 0.88 | $6.3×10^{-4}$ | 0.70 | 0.067 |
| 6625 | ENSG00000260136.6 | 0.65 | $6.3×10^{-4}$ | 1.18 | $5.5×10^{-5}$ |
| 6626 | BPNT2 | 0.34 | $6.3×10^{-4}$ | 0.34 | $5.3×10^{-5}$ |
| 6627 | POLI | -0.55 | $6.3×10^{-4}$ | -0.83 | $3.1×10^{-5}$ |
| 6628 | SIRT2 | 0.87 | $6.3×10^{-4}$ | 0.23 | 0.004 |
| 6629 | PMFBP1 | -2.07 | $6.3×10^{-4}$ | -1.00 | 0.283 |
| 6630 | SYNE4 | 1.85 | $6.3×10^{-4}$ | 2.83 | 0.001 |
| 6631 | TP73-AS1 | 0.40 | $6.4×10^{-4}$ | 0.39 | $7.9×10^{-5}$ |
| 6632 | PTER | -0.58 | $6.4×10^{-4}$ | -0.39 | 0.008 |
| 6633 | SURF6 | 0.62 | $6.4×10^{-4}$ | 0.85 | $2.8×10^{-6}$ |
| 6634 | STRN | -0.40 | $6.4×10^{-4}$ | -0.50 | 0.001 |
| 6635 | GGCT | 0.43 | $6.4×10^{-4}$ | 0.32 | 0.008 |
| 6636 | KNOP1 | 0.56 | $6.4×10^{-4}$ | 0.29 | 0.007 |
| 6637 | ENSG00000278713.1 | 1.45 | $6.4×10^{-4}$ | 2.64 | $8.7×10^{-4}$ |
| 6638 | ZNF287 | 0.83 | $6.4×10^{-4}$ | 0.19 | 0.085 |
| 6639 | CYB5B | -0.28 | $6.4×10^{-4}$ | -0.43 | $2.9×10^{-5}$ |
| 6640 | YPEL3-DT | 1.07 | $6.4×10^{-4}$ | 0.87 | 0.015 |
| 6641 | RBM28 | -0.41 | $6.4×10^{-4}$ | -0.24 | 0.039 |
| 6642 | CAMK2N1 | 0.38 | $6.5×10^{-4}$ | 0.33 | 0.003 |
| 6643 | CD79B | 1.30 | $6.5×10^{-4}$ | 2.01 | $8.0×10^{-4}$ |
| 6644 | PAXX | 0.37 | $6.5×10^{-4}$ | 0.08 | 0.548 |
| 6645 | PLB1 | 1.17 | $6.5×10^{-4}$ | 1.31 | $4.3×10^{-4}$ |
| 6646 | LINC02714 | 1.78 | $6.5×10^{-4}$ | 2.02 | 0.012 |
| 6647 | REXO1 | 0.35 | $6.5×10^{-4}$ | 0.53 | $4.4×10^{-4}$ |

| Rank | Gene identifier | Versus all log2FC | Versus all q value | Versus healthy log2FC | Versus healthy q value |
|---|---|---|---|---|---|
| 6648 | LINC00653 | 1.04 | $6.5×10^{-4}$ | 0.99 | 0.004 |
| 6649 | SCX | 1.05 | $6.5×10^{-4}$ | 1.25 | $1.1×10^{-4}$ |
| 6650 | A1BG | 0.86 | $6.5×10^{-4}$ | 0.26 | 0.184 |
| 6651 | LCP1 | 1.23 | $6.5×10^{-4}$ | 0.66 | 0.024 |
| 6652 | ENSG00000288911.1 | 1.20 | $6.5×10^{-4}$ | 1.37 | 0.027 |
| 6653 | TRPM4 | -0.55 | $6.5×10^{-4}$ | -0.57 | $1.4×10^{-5}$ |
| 6654 | WDR6 | 0.61 | $6.5×10^{-4}$ | 0.33 | $2.2×10^{-5}$ |
| 6655 | SMUG1 | 0.38 | $6.5×10^{-4}$ | 0.39 | $4.3×10^{-4}$ |
| 6656 | ENSG00000279227.1 | 0.86 | $6.6×10^{-4}$ | 0.91 | 0.002 |
| 6657 | LMO7 | -1.87 | $6.6×10^{-4}$ | -1.20 | $5.8×10^{-7}$ |
| 6658 | RN7SL812P | 1.71 | $6.6×10^{-4}$ | 1.67 | 0.072 |
| 6659 | ENSG00000272030.1 | 0.61 | $6.6×10^{-4}$ | 0.77 | 0.006 |
| 6660 | SNORA14B | 1.27 | $6.6×10^{-4}$ | 1.77 | 0.005 |
| 6661 | TMEM131 | -0.36 | $6.6×10^{-4}$ | -0.59 | $3.6×10^{-6}$ |
| 6662 | ENSG00000234639.1 | 2.04 | $6.6×10^{-4}$ | 2.57 | 0.007 |
| 6663 | CHMP3 | 0.39 | $6.6×10^{-4}$ | 0.19 | 0.006 |
| 6664 | TCERG1L-AS1 | 1.44 | $6.6×10^{-4}$ | 1.26 | 0.108 |
| 6665 | ENSG00000259562.2 | 1.29 | $6.6×10^{-4}$ | 1.22 | 0.058 |
| 6666 | H4C3 | 1.66 | $6.6×10^{-4}$ | 2.24 | 0.003 |
| 6667 | YME1L1 | -0.38 | $6.6×10^{-4}$ | -0.15 | 0.017 |
| 6668 | PEA15 | 0.76 | $6.6×10^{-4}$ | 1.00 | $2.7×10^{-6}$ |
| 6669 | VPS11 | 0.24 | $6.6×10^{-4}$ | 0.28 | 0.001 |
| 6670 | PIGBOS1 | -0.65 | $6.6×10^{-4}$ | -0.22 | 0.203 |
| 6671 | KRT33B | 2.43 | $6.6×10^{-4}$ | 3.72 | $4.3×10^{-4}$ |
| 6672 | ENSG00000228293.1 | 1.87 | $6.7×10^{-4}$ | 2.13 | 0.024 |
| 6673 | ENSG00000273733.1 | 1.70 | $6.7×10^{-4}$ | 1.43 | 0.057 |
| 6674 | SF3B6 | 0.43 | $6.7×10^{-4}$ | 0.30 | 0.008 |
| 6675 | INSYN2A | 1.67 | $6.7×10^{-4}$ | 1.04 | $2.2×10^{-4}$ |
| 6676 | OTUD6B-AS1 | 0.73 | $6.7×10^{-4}$ | 0.36 | 0.003 |
| 6677 | LINC00840 | 1.60 | $6.7×10^{-4}$ | 0.96 | 0.015 |
| 6678 | H2AC21 | 1.93 | $6.7×10^{-4}$ | 1.94 | 0.012 |
| 6679 | NOL11 | -0.34 | $6.7×10^{-4}$ | -0.39 | 0.002 |
| 6680 | PDE7B | -0.88 | $6.7×10^{-4}$ | -1.28 | $8.3×10^{-5}$ |
| 6681 | CPLANE1 | -0.86 | $6.7×10^{-4}$ | -1.14 | $2.8×10^{-4}$ |
| 6682 | ASRGL1 | 1.73 | $6.7×10^{-4}$ | 3.04 | $3.2×10^{-4}$ |
| 6683 | SLC18B1 | -1.50 | $6.7×10^{-4}$ | -0.87 | 0.002 |
| 6684 | PIGZ | 0.99 | $6.7×10^{-4}$ | 0.21 | 0.056 |
| 6685 | ZNF418 | -0.96 | $6.7×10^{-4}$ | -0.84 | 0.012 |
| 6686 | SMIM27 | 0.49 | $6.7×10^{-4}$ | 0.77 | $5.2×10^{-4}$ |
| 6687 | ENSG00000243144.7 | 1.70 | $6.7×10^{-4}$ | 1.06 | 0.205 |
| 6688 | ENSG00000270117.1 | 1.57 | $6.7×10^{-4}$ | 1.95 | 0.013 |
| 6689 | CD164L2 | 2.15 | $6.7×10^{-4}$ | 2.79 | 0.002 |
| 6690 | PDK1 | -0.70 | $6.8×10^{-4}$ | -0.60 | $3.9×10^{-5}$ |
| 6691 | ENSG00000265478.2 | 1.27 | $6.8×10^{-4}$ | 1.11 | 0.029 |
| 6692 | ENSG00000286375.1 | 1.73 | $6.8×10^{-4}$ | 1.94 | 0.033 |
| 6693 | SSBP3 | -0.68 | $6.8×10^{-4}$ | -0.76 | $9.0×10^{-6}$ |
| 6694 | MAP2K5-DT | 1.09 | $6.8×10^{-4}$ | 1.08 | 0.009 |
| 6695 | HLX-AS1 | 0.78 | $6.8×10^{-4}$ | 1.03 | 0.004 |
| 6696 | DEF6 | 1.10 | $6.8×10^{-4}$ | 1.11 | 0.015 |
| 6697 | DIO2 | 1.92 | $6.8×10^{-4}$ | 3.86 | $3.2×10^{-5}$ |

| Rank | Gene identifier | Versus all log2FC | Versus all q value | Versus healthy log2FC | Versus healthy q value |
| --- | --- | --- | --- | --- | --- |
| 6698 | CDH3 | 2.20 | $6.8×10^{-4}$ | 2.96 | 0.01 |
| 6699 | DGLUCY | -0.76 | $6.8×10^{-4}$ | -0.80 | $6.9×10^{-6}$ |
| 6700 | PXT1 | 2.20 | $6.8×10^{-4}$ | 3.68 | $3.5×10^{-5}$ |
| 6701 | ENSG00000227158.1 | 1.25 | $6.8×10^{-4}$ | 1.04 | 0.002 |
| 6702 | INSIG2 | -0.40 | $6.8×10^{-4}$ | -0.47 | 0.006 |
| 6703 | SP140L | -1.18 | $6.8×10^{-4}$ | -0.68 | $2.1×10^{-5}$ |
| 6704 | NCAPD2 | -0.67 | $6.8×10^{-4}$ | -1.06 | $1.4×10^{-6}$ |
| 6705 | FLACC1 | -1.05 | $6.8×10^{-4}$ | -0.82 | 0.1 |
| 6706 | ENSG00000279369.1 | -1.16 | $6.8×10^{-4}$ | -0.79 | 0.027 |
| 6707 | ENSG00000259725.1 | 1.72 | $6.8×10^{-4}$ | 2.30 | 0.001 |
| 6708 | ANKHD1-DT | 0.96 | $6.8×10^{-4}$ | 1.60 | 0.005 |
| 6709 | SYBU | 0.99 | $6.9×10^{-4}$ | 0.71 | $8.3×10^{-5}$ |
| 6710 | KIAA0319L | -0.50 | $6.9×10^{-4}$ | -0.40 | $2.3×10^{-4}$ |
| 6711 | PPFIA2 | -1.32 | $6.9×10^{-4}$ | -2.03 | $1.4×10^{-6}$ |
| 6712 | OSBPL9 | -0.41 | $6.9×10^{-4}$ | -0.36 | 0.001 |
| 6713 | PTOV1-AS2 | -0.99 | $6.9×10^{-4}$ | -0.50 | 0.254 |
| 6714 | CEP112 | -0.73 | $6.9×10^{-4}$ | -0.83 | $2.4×10^{-4}$ |
| 6715 | METTL24 | -2.12 | $6.9×10^{-4}$ | -1.54 | 0.047 |
| 6716 | ATIC | -0.33 | $6.9×10^{-4}$ | -0.44 | $2.3×10^{-5}$ |
| 6717 | CETN2 | 0.47 | $6.9×10^{-4}$ | 0.21 | 0.02 |
| 6718 | HMGN2P40 | 2.14 | $6.9×10^{-4}$ | 2.52 | 0.006 |
| 6719 | ENSG00000259083.1 | 1.80 | $6.9×10^{-4}$ | 1.46 | 0.063 |
| 6720 | MARK2 | -0.40 | $6.9×10^{-4}$ | -0.18 | 0.04 |
| 6721 | ITPRIPL1 | 0.90 | $6.9×10^{-4}$ | 0.82 | 0.004 |
| 6722 | ENSG00000288999.1 | 1.06 | $6.9×10^{-4}$ | 1.36 | $3.9×10^{-4}$ |
| 6723 | ENSG00000287104.1 | 0.74 | $6.9×10^{-4}$ | 0.32 | 0.046 |
| 6724 | TACO1 | 0.46 | $6.9×10^{-4}$ | 0.35 | 0.004 |
| 6725 | POLD2 | 0.69 | $7.0×10^{-4}$ | 0.19 | 0.087 |
| 6726 | CFAP410 | 0.59 | $7.0×10^{-4}$ | 0.31 | 0.006 |
| 6727 | FBXO21 | -0.44 | $7.0×10^{-4}$ | -0.69 | $6.1×10^{-5}$ |
| 6728 | ABCA17P | 1.99 | $7.0×10^{-4}$ | 1.72 | 0.037 |
| 6729 | ENSG00000285796.1 | 0.66 | $7.0×10^{-4}$ | 0.90 | $6.8×10^{-4}$ |
| 6730 | SLC52A2 | 0.49 | $7.0×10^{-4}$ | 0.71 | $5.7×10^{-4}$ |
| 6731 | PRELID3A | 0.63 | $7.1×10^{-4}$ | 0.39 | 0.007 |
| 6732 | PRKACA | 0.74 | $7.1×10^{-4}$ | 0.38 | $1.3×10^{-4}$ |
| 6733 | PTPRA | -1.04 | $7.1×10^{-4}$ | -0.84 | $2.1×10^{-5}$ |
| 6734 | RNF13 | -0.97 | $7.1×10^{-4}$ | -0.65 | $5.3×10^{-6}$ |
| 6735 | USP3-AS1 | 1.66 | $7.1×10^{-4}$ | 2.10 | 0.006 |
| 6736 | ENSG00000236283.5 | 2.02 | $7.1×10^{-4}$ | 3.62 | $2.2×10^{-5}$ |
| 6737 | SRP68 | -0.20 | $7.1×10^{-4}$ | -0.22 | $5.9×10^{-4}$ |
| 6738 | GFI1 | -1.70 | $7.1×10^{-4}$ | -1.12 | 0.202 |
| 6739 | HYI-AS1 | 1.71 | $7.1×10^{-4}$ | 2.16 | 0.004 |
| 6740 | LINC01063 | 1.68 | $7.1×10^{-4}$ | 1.90 | 0.01 |
| 6741 | ENSG00000273139.1 | 1.63 | $7.2×10^{-4}$ | 1.51 | 0.044 |
| 6742 | CDHR1 | 1.60 | $7.2×10^{-4}$ | 1.32 | 0.004 |
| 6743 | TBX3 | -0.87 | $7.2×10^{-4}$ | -0.47 | $1.1×10^{-5}$ |
| 6744 | ENSG00000288053.1 | 2.18 | $7.2×10^{-4}$ | 1.92 | 0.083 |
| 6745 | ATP6V1E2 | 0.92 | $7.2×10^{-4}$ | 0.47 | 0.037 |
| 6746 | TMEM39B | -0.53 | $7.2×10^{-4}$ | -0.76 | $1.0×10^{-4}$ |
| 6747 | C1RL-AS1 | -1.08 | $7.2×10^{-4}$ | -0.42 | 0.066 |

| Rank | Gene identifier | Versus all log2FC | Versus all q value | Versus healthy log2FC | Versus healthy q value |
| --- | --- | --- | --- | --- | --- |
| 6748 | LINC02801 | 1.63 | $7.3×10^{-4}$ | 2.59 | $1.6×10^{-4}$ |
| 6749 | ENSG00000203565.3 | 2.10 | $7.3×10^{-4}$ | 2.90 | $6.9×10^{-4}$ |
| 6750 | MMS22L | -0.72 | $7.3×10^{-4}$ | -1.17 | $6.5×10^{-5}$ |
| 6751 | ID4 | 1.79 | $7.3×10^{-4}$ | 2.70 | $9.8×10^{-4}$ |
| 6752 | GPR89A | -0.29 | $7.3×10^{-4}$ | -0.31 | 0.007 |
| 6753 | GNA15-DT | 2.31 | $7.3×10^{-4}$ | 3.30 | $8.9×10^{-4}$ |
| 6754 | BAZ1A | -1.02 | $7.3×10^{-4}$ | -0.35 | $9.0×10^{-4}$ |
| 6755 | ENSG00000269940.1 | -0.55 | $7.3×10^{-4}$ | -0.84 | $2.5×10^{-4}$ |
| 6756 | ENSG00000275263.1 | 1.49 | $7.3×10^{-4}$ | 1.64 | 0.01 |
| 6757 | TMEM231 | 0.43 | $7.3×10^{-4}$ | 0.13 | 0.128 |
| 6758 | RAB35 | 0.28 | $7.3×10^{-4}$ | 0.42 | $8.2×10^{-5}$ |
| 6759 | LINC02478 | 1.99 | $7.4×10^{-4}$ | 3.69 | $4.0×10^{-5}$ |
| 6760 | PCNT | -0.73 | $7.4×10^{-4}$ | -1.19 | $2.1×10^{-6}$ |
| 6761 | ENSG00000287255.2 | 1.76 | $7.4×10^{-4}$ | 2.42 | $6.9×10^{-4}$ |
| 6762 | FAM86C2P | 0.87 | $7.4×10^{-4}$ | 0.30 | 0.074 |
| 6763 | TRMU | 0.36 | $7.4×10^{-4}$ | 0.43 | 0.002 |
| 6764 | BAHD1 | 0.55 | $7.4×10^{-4}$ | 0.38 | $4.3×10^{-4}$ |
| 6765 | LINC02324 | 1.99 | $7.4×10^{-4}$ | 1.92 | 0.053 |
| 6766 | ENSG00000286128.1 | 1.59 | $7.4×10^{-4}$ | 1.98 | 0.007 |
| 6767 | ENSG00000260633.1 | 1.85 | $7.4×10^{-4}$ | 1.86 | 0.037 |
| 6768 | SNAI1 | 0.84 | $7.4×10^{-4}$ | 1.54 | $3.1×10^{-6}$ |
| 6769 | ENSG00000286022.1 | 1.78 | $7.5×10^{-4}$ | 2.37 | 0.014 |
| 6770 | TSNARE1 | -0.60 | $7.5×10^{-4}$ | -0.79 | $5.2×10^{-4}$ |
| 6771 | MGAT2 | 0.38 | $7.5×10^{-4}$ | 0.47 | $1.0×10^{-4}$ |
| 6772 | ENSG00000264125.1 | 1.77 | $7.5×10^{-4}$ | 1.87 | 0.054 |
| 6773 | LINC01385 | 1.65 | $7.5×10^{-4}$ | 1.89 | 0.009 |
| 6774 | GGPS1 | -0.55 | $7.5×10^{-4}$ | -0.38 | 0.003 |
| 6775 | MKKS | 0.37 | $7.5×10^{-4}$ | 0.12 | 0.186 |
| 6776 | SDHB | 0.26 | $7.5×10^{-4}$ | 0.22 | 0.057 |
| 6777 | CUL3 | -0.48 | $7.5×10^{-4}$ | -0.71 | $9.2×10^{-6}$ |
| 6778 | SH3D19 | -0.72 | $7.6×10^{-4}$ | -1.26 | $1.3×10^{-5}$ |
| 6779 | MORF4L2-AS1 | 1.48 | $7.6×10^{-4}$ | 1.31 | 0.027 |
| 6780 | SOAT1 | -0.53 | $7.6×10^{-4}$ | -0.20 | 0.041 |
| 6781 | SELENOO | -0.92 | $7.6×10^{-4}$ | -0.58 | $5.9×10^{-5}$ |
| 6782 | DCAF17 | -0.41 | $7.6×10^{-4}$ | -0.47 | 0.001 |
| 6783 | LINC02458 | 1.94 | $7.7×10^{-4}$ | 3.19 | $3.5×10^{-5}$ |
| 6784 | RAI2 | 0.78 | $7.7×10^{-4}$ | 0.68 | 0.031 |
| 6785 | NUSAP1 | -0.76 | $7.7×10^{-4}$ | -1.15 | $5.8×10^{-7}$ |
| 6786 | TMEM44-AS1 | 0.79 | $7.7×10^{-4}$ | 0.75 | 0.027 |
| 6787 | H2BC11 | 1.18 | $7.7×10^{-4}$ | 2.14 | $2.1×10^{-7}$ |
| 6788 | METTL2B | -0.38 | $7.7×10^{-4}$ | -0.56 | $2.9×10^{-5}$ |
| 6789 | ATF7 | -0.42 | $7.7×10^{-4}$ | -0.47 | $8.4×10^{-4}$ |
| 6790 | AJUBA-DT | 1.37 | $7.7×10^{-4}$ | 0.60 | 0.073 |
| 6791 | SLC16A9 | 1.98 | $7.7×10^{-4}$ | 3.80 | $2.4×10^{-6}$ |
| 6792 | ENSG00000248751.6 | 2.14 | $7.7×10^{-4}$ | 2.14 | 0.038 |
| 6793 | RAD51C | 0.61 | $7.7×10^{-4}$ | 0.15 | 0.274 |
| 6794 | ARHGAP11A | -0.57 | $7.7×10^{-4}$ | -0.93 | $2.3×10^{-6}$ |
| 6795 | ENSG00000257829.1 | 2.25 | $7.7×10^{-4}$ | 3.64 | $2.5×10^{-5}$ |
| 6796 | SP100 | -1.59 | $7.7×10^{-4}$ | -0.88 | $1.6×10^{-5}$ |
| 6797 | ENSG00000249679.3 | 1.59 | $7.7×10^{-4}$ | 2.06 | 0.004 |

| Rank | Gene identifier | Versus all log2FC | Versus all q value | Versus healthy log2FC | Versus healthy q value |
| --- | --- | --- | --- | --- | --- |
| 6798 | PDZD7 | 1.12 | $7.7×10^{-4}$ | 0.32 | 0.025 |
| 6799 | GATD3A | 0.41 | $7.8×10^{-4}$ | 0.15 | 0.253 |
| 6800 | VANGL1 | -0.88 | $7.8×10^{-4}$ | -0.80 | $5.9×10^{-6}$ |
| 6801 | TMEM263 | -0.31 | $7.8×10^{-4}$ | -0.47 | $5.3×10^{-5}$ |
| 6802 | PCOLCE2 | 0.63 | $7.8×10^{-4}$ | 0.63 | 0.003 |
| 6803 | OSBPL1A | -0.48 | $7.8×10^{-4}$ | -0.63 | $4.0×10^{-4}$ |
| 6804 | ENSG00000288598.2 | 1.82 | $7.8×10^{-4}$ | 3.38 | $7.4×10^{-5}$ |
| 6805 | TMEM44 | -0.68 | $7.8×10^{-4}$ | -0.89 | $1.6×10^{-5}$ |
| 6806 | ZMYM1 | -0.65 | $7.8×10^{-4}$ | -0.86 | $2.6×10^{-5}$ |
| 6807 | ZNNT1 | 0.87 | $7.8×10^{-4}$ | 0.27 | 0.294 |
| 6808 | NPHP3 | -0.34 | $7.8×10^{-4}$ | -0.37 | 0.003 |
| 6809 | PRDM2 | -0.45 | $7.8×10^{-4}$ | -0.18 | 0.201 |
| 6810 | CLIC4 | -0.67 | $7.8×10^{-4}$ | -0.34 | $3.2×10^{-5}$ |
| 6811 | ODF3L2 | 1.53 | $7.8×10^{-4}$ | 1.07 | 0.1 |
| 6812 | ENSG00000224215.1 | 1.46 | $7.8×10^{-4}$ | 1.49 | 0.046 |
| 6813 | CREG1 | 0.44 | $7.9×10^{-4}$ | 0.55 | $3.5×10^{-4}$ |
| 6814 | FN1 | -0.44 | $7.9×10^{-4}$ | -0.56 | $4.5×10^{-4}$ |
| 6815 | CACTIN | 0.29 | $7.9×10^{-4}$ | 0.35 | 0.013 |
| 6816 | CARD10 | 0.68 | $7.9×10^{-4}$ | 0.56 | $7.8×10^{-4}$ |
| 6817 | GTF2IP12 | -0.53 | $7.9×10^{-4}$ | -0.28 | 0.143 |
| 6818 | PLEKHG5 | 0.76 | $7.9×10^{-4}$ | 0.75 | $1.4×10^{-6}$ |
| 6819 | CDC42EP3 | -0.69 | $7.9×10^{-4}$ | -0.73 | $3.3×10^{-7}$ |
| 6820 | MATN3 | 0.35 | $7.9×10^{-4}$ | 0.29 | 0.043 |
| 6821 | MOB2 | -0.44 | $7.9×10^{-4}$ | -0.40 | $3.6×10^{-4}$ |
| 6822 | PADI3 | 2.08 | $7.9×10^{-4}$ | 1.12 | 0.016 |
| 6823 | ENSG00000277763.1 | 1.75 | $8.0×10^{-4}$ | 1.48 | 0.023 |
| 6824 | ENSG00000280173.1 | -0.65 | $8.0×10^{-4}$ | -0.26 | 0.495 |
| 6825 | ENSG00000275880.1 | 0.83 | $8.0×10^{-4}$ | 1.67 | $1.3×10^{-4}$ |
| 6826 | ERF | 0.49 | $8.0×10^{-4}$ | 0.67 | $1.5×10^{-5}$ |
| 6827 | KCNK4 | 2.76 | $8.0×10^{-4}$ | 2.98 | 0.017 |
| 6828 | WBP1L | -0.71 | $8.0×10^{-4}$ | -0.74 | $4.4×10^{-6}$ |
| 6829 | SEC31B | 0.53 | $8.0×10^{-4}$ | 0.81 | $2.1×10^{-4}$ |
| 6830 | PCCA-DT | 0.97 | $8.0×10^{-4}$ | 0.34 | 0.071 |
| 6831 | CDT1 | -0.56 | $8.1×10^{-4}$ | -0.85 | $1.3×10^{-5}$ |
| 6832 | ENSG00000272582.1 | 1.48 | $8.1×10^{-4}$ | 1.87 | 0.016 |
| 6833 | ENSG00000229261.1 | 2.14 | $8.1×10^{-4}$ | 3.37 | $8.8×10^{-5}$ |
| 6834 | ENSG00000289501.1 | 1.81 | $8.1×10^{-4}$ | 2.48 | 0.003 |
| 6835 | TMEM263-DT | 1.24 | $8.1×10^{-4}$ | 0.70 | 0.019 |
| 6836 | ADAD2 | 1.57 | $8.2×10^{-4}$ | 1.95 | 0.015 |
| 6837 | PKIA | 1.19 | $8.2×10^{-4}$ | 0.66 | $2.5×10^{-4}$ |
| 6838 | ENSG00000277602.1 | 1.82 | $8.2×10^{-4}$ | 2.15 | 0.006 |
| 6839 | PSORS1C3 | 1.83 | $8.2×10^{-4}$ | 2.54 | 0.001 |
| 6840 | YJU2 | -0.67 | $8.2×10^{-4}$ | -0.32 | 0.002 |
| 6841 | GSTZ1 | 0.39 | $8.2×10^{-4}$ | 0.28 | 0.019 |
| 6842 | CFAP54 | -0.86 | $8.2×10^{-4}$ | -0.28 | 0.424 |
| 6843 | CIP2A | -0.64 | $8.2×10^{-4}$ | -0.87 | $2.6×10^{-4}$ |
| 6844 | ENSG00000231170.7 | 1.82 | $8.2×10^{-4}$ | 2.71 | 0.001 |
| 6845 | TMEM80 | -0.38 | $8.3×10^{-4}$ | -0.34 | 0.039 |
| 6846 | ENSG00000185065.6 | 1.33 | $8.3×10^{-4}$ | 1.02 | 0.005 |
| 6847 | ENSG00000267127.7 | 1.31 | $8.3×10^{-4}$ | 1.02 | 0.034 |

| Rank | Gene identifier | Versus all log2FC | Versus all q value | Versus healthy log2FC | Versus healthy q value |
| --- | --- | --- | --- | --- | --- |
| 6848 | HS6ST1 | 0.71 | $8.3×10^{-4}$ | 0.30 | $4.9×10^{-5}$ |
| 6849 | ENSG00000261270.1 | 1.72 | $8.3×10^{-4}$ | 2.36 | $1.9×10^{-4}$ |
| 6850 | STPG1 | 0.73 | $8.3×10^{-4}$ | 0.38 | 0.003 |
| 6851 | RNASEH1 | 0.50 | $8.3×10^{-4}$ | 0.51 | $2.8×10^{-6}$ |
| 6852 | EXOSC4 | 0.36 | $8.3×10^{-4}$ | 0.39 | 0.029 |
| 6853 | ENSG00000257611.1 | 1.77 | $8.3×10^{-4}$ | 1.74 | 0.056 |
| 6854 | PTPRG-AS1 | 0.84 | $8.3×10^{-4}$ | 0.38 | 0.144 |
| 6855 | ZNF30 | 0.76 | $8.4×10^{-4}$ | 0.47 | 0.006 |
| 6856 | ENSG00000288019.1 | 1.66 | $8.4×10^{-4}$ | 2.22 | 0.003 |
| 6857 | SETBP1 | -0.78 | $8.4×10^{-4}$ | -1.08 | $5.7×10^{-5}$ |
| 6858 | ADAT1 | -0.37 | $8.4×10^{-4}$ | -0.38 | 0.012 |
| 6859 | DOC2B | -2.03 | $8.4×10^{-4}$ | -0.87 | 0.284 |
| 6860 | NOTCH2NLA | -1.04 | $8.4×10^{-4}$ | -0.62 | $9.0×10^{-4}$ |
| 6861 | PRKAA1 | -0.29 | $8.4×10^{-4}$ | -0.34 | 0.013 |
| 6862 | HS2ST1 | -0.49 | $8.4×10^{-4}$ | -0.76 | $1.1×10^{-5}$ |
| 6863 | TWF1 | 0.21 | $8.4×10^{-4}$ | 0.13 | 0.032 |
| 6864 | ENSG00000286013.1 | 2.15 | $8.4×10^{-4}$ | 2.90 | $4.5×10^{-4}$ |
| 6865 | MIOS-DT | 1.52 | $8.4×10^{-4}$ | 1.64 | 0.006 |
| 6866 | ENSG00000259286.3 | 1.49 | $8.4×10^{-4}$ | 1.28 | 0.199 |
| 6867 | ZNF516-DT | 1.58 | $8.4×10^{-4}$ | 1.33 | 0.005 |
| 6868 | ENSG00000272505.1 | -1.98 | $8.4×10^{-4}$ | -0.04 | 0.976 |
| 6869 | GAS6-AS1 | 1.73 | $8.5×10^{-4}$ | 0.74 | $2.2×10^{-5}$ |
| 6870 | CCDC146 | -1.79 | $8.5×10^{-4}$ | -1.37 | $2.5×10^{-4}$ |
| 6871 | CLDN9 | 2.02 | $8.5×10^{-4}$ | 1.77 | 0.03 |
| 6872 | PLAU | 0.84 | $8.5×10^{-4}$ | 0.72 | $1.1×10^{-5}$ |
| 6873 | PGP | 0.44 | $8.5×10^{-4}$ | 0.20 | 0.145 |
| 6874 | SPEGNB | 1.47 | $8.5×10^{-4}$ | 1.10 | 0.011 |
| 6875 | ADCY10 | 1.52 | $8.5×10^{-4}$ | 2.20 | $1.9×10^{-4}$ |
| 6876 | CYGB | 0.75 | $8.5×10^{-4}$ | 1.07 | $5.1×10^{-4}$ |
| 6877 | ENSG00000233397.3 | 1.39 | $8.5×10^{-4}$ | 1.98 | $5.3×10^{-4}$ |
| 6878 | NFKBID | -0.82 | $8.6×10^{-4}$ | -0.87 | 0.001 |
| 6879 | LSM1 | 0.39 | $8.6×10^{-4}$ | 0.57 | $1.8×10^{-4}$ |
| 6880 | RFLNB | 0.95 | $8.6×10^{-4}$ | 0.42 | 0.003 |
| 6881 | PLEKHB1 | 1.67 | $8.6×10^{-4}$ | 0.76 | 0.048 |
| 6882 | ZNF618 | -1.30 | $8.6×10^{-4}$ | -1.13 | $1.9×10^{-5}$ |
| 6883 | ENSG00000236833.1 | 2.20 | $8.6×10^{-4}$ | 2.58 | 0.012 |
| 6884 | PFN1 | 0.40 | $8.6×10^{-4}$ | 0.14 | 0.273 |
| 6885 | TTLL13P | 1.93 | $8.7×10^{-4}$ | 2.59 | 0.006 |
| 6886 | NDUFB7 | 0.47 | $8.7×10^{-4}$ | 0.28 | 0.03 |
| 6887 | IGFBP3 | 0.70 | $8.7×10^{-4}$ | 0.14 | 0.532 |
| 6888 | ENSG00000245025.3 | -1.03 | $8.7×10^{-4}$ | -0.27 | 0.139 |
| 6889 | ENSG00000287851.1 | 1.71 | $8.7×10^{-4}$ | 3.66 | $2.3×10^{-6}$ |
| 6890 | NXT1 | 0.80 | $8.7×10^{-4}$ | 1.12 | $1.5×10^{-4}$ |
| 6891 | GPR68 | 0.98 | $8.7×10^{-4}$ | 0.48 | 0.024 |
| 6892 | UBE3D | -0.79 | $8.7×10^{-4}$ | -0.95 | 0.004 |
| 6893 | SUGP1 | -0.46 | $8.8×10^{-4}$ | -0.22 | 0.014 |
| 6894 | E2F7 | 1.07 | $8.8×10^{-4}$ | 1.04 | $5.9×10^{-6}$ |
| 6895 | RSBN1 | -0.41 | $8.8×10^{-4}$ | -0.23 | 0.058 |
| 6896 | BABAM1 | 0.41 | $8.8×10^{-4}$ | 0.16 | 0.13 |
| 6897 | SNHG32 | 0.58 | $8.8×10^{-4}$ | 0.84 | $7.7×10^{-5}$ |

| Rank | Gene identifier | Versus all log2FC | Versus all q value | Versus healthy log2FC | Versus healthy q value |
|---|---|---|---|---|---|
| 6898 | ASPM | -0.95 | $8.9×10^{-4}$ | -1.42 | $3.2×10^{-6}$ |
| 6899 | FLRT2 | -1.08 | $8.9×10^{-4}$ | -1.01 | $2.2×10^{-6}$ |
| 6900 | SMIM14 | -0.71 | $8.9×10^{-4}$ | -0.48 | $1.5×10^{-4}$ |
| 6901 | AARS1 | -0.92 | $8.9×10^{-4}$ | -0.99 | $1.3×10^{-7}$ |
| 6902 | ARSD | 0.47 | $8.9×10^{-4}$ | 0.38 | $5.4×10^{-5}$ |
| 6903 | KIF4A | -0.73 | $8.9×10^{-4}$ | -1.14 | $2.6×10^{-6}$ |
| 6904 | TAB2 | -0.49 | $9.0×10^{-4}$ | -0.28 | 0.002 |
| 6905 | ZNF391 | 1.00 | $9.0×10^{-4}$ | 0.95 | 0.001 |
| 6906 | STARD3 | 0.46 | $9.0×10^{-4}$ | 0.42 | $8.6×10^{-4}$ |
| 6907 | MANSC4 | 1.77 | $9.0×10^{-4}$ | 2.18 | 0.027 |
| 6908 | DPF1 | 0.93 | $9.0×10^{-4}$ | 0.66 | 0.009 |
| 6909 | PTPN21 | -0.51 | $9.0×10^{-4}$ | -0.71 | $2.4×10^{-4}$ |
| 6910 | ENSG00000287855.1 | 1.64 | $9.0×10^{-4}$ | 2.10 | 0.016 |
| 6911 | ENSG00000260628.5 | -0.86 | $9.0×10^{-4}$ | -0.32 | 0.501 |
| 6912 | GBE1 | -0.62 | $9.0×10^{-4}$ | -0.97 | $7.0×10^{-7}$ |
| 6913 | FNTB | 0.40 | $9.0×10^{-4}$ | 0.17 | 0.183 |
| 6914 | PCMT1 | -0.36 | $9.1×10^{-4}$ | -0.57 | $2.2×10^{-6}$ |
| 6915 | SERPINB10 | 2.20 | $9.1×10^{-4}$ | 1.85 | 0.14 |
| 6916 | PCOLCE-AS1 | 0.96 | $9.1×10^{-4}$ | 1.06 | 0.011 |
| 6917 | C1ORF74 | 0.61 | $9.1×10^{-4}$ | 0.40 | 0.021 |
| 6918 | BEND7 | -0.71 | $9.1×10^{-4}$ | -0.63 | 0.001 |
| 6919 | RPS3AP38 | -1.61 | $9.1×10^{-4}$ | -0.24 | 0.806 |
| 6920 | DCTPP1 | 0.38 | $9.1×10^{-4}$ | 0.33 | 0.024 |
| 6921 | SREBF1 | -0.90 | $9.1×10^{-4}$ | -1.29 | $3.6×10^{-7}$ |
| 6922 | GTPBP10 | -0.52 | $9.2×10^{-4}$ | -0.20 | 0.084 |
| 6923 | ICOSLG | 0.76 | $9.2×10^{-4}$ | 0.85 | $3.2×10^{-4}$ |
| 6924 | NREP | -0.88 | $9.2×10^{-4}$ | -1.05 | $1.1×10^{-4}$ |
| 6925 | RAB13 | -0.33 | $9.2×10^{-4}$ | -0.22 | 0.014 |
| 6926 | TBILA | 2.13 | $9.2×10^{-4}$ | 3.08 | $2.4×10^{-4}$ |
| 6927 | ENSG00000237950.3 | 1.67 | $9.2×10^{-4}$ | 3.11 | $3.9×10^{-5}$ |
| 6928 | ENSG00000286190.2 | 1.10 | $9.2×10^{-4}$ | 0.92 | 0.001 |
| 6929 | ZNF107 | -1.75 | $9.2×10^{-4}$ | -1.20 | $3.1×10^{-6}$ |
| 6930 | ENSG00000254443.1 | 1.28 | $9.2×10^{-4}$ | 1.44 | 0.052 |
| 6931 | SIM2 | -0.59 | $9.2×10^{-4}$ | -0.23 | 0.201 |
| 6932 | RPL15 | 0.47 | $9.2×10^{-4}$ | 0.26 | $4.3×10^{-4}$ |
| 6933 | HIRIP3 | 0.69 | $9.2×10^{-4}$ | 0.04 | 0.785 |
| 6934 | DUSP16 | -0.69 | $9.2×10^{-4}$ | -0.31 | 0.003 |
| 6935 | CADPS | -1.40 | $9.2×10^{-4}$ | -1.32 | 0.013 |
| 6936 | ENSG00000279186.1 | 1.70 | $9.2×10^{-4}$ | 1.54 | 0.062 |
| 6937 | RFESD | 0.64 | $9.2×10^{-4}$ | 0.66 | 0.012 |
| 6938 | DLL1 | -1.50 | $9.2×10^{-4}$ | -0.42 | 0.025 |
| 6939 | KCTD3 | -0.70 | $9.2×10^{-4}$ | -0.94 | $3.1×10^{-5}$ |
| 6940 | BHLHA9 | 1.63 | $9.2×10^{-4}$ | 2.00 | 0.015 |
| 6941 | ENSG00000268108.1 | 1.83 | $9.2×10^{-4}$ | 3.33 | $6.3×10^{-6}$ |
| 6942 | ENSG00000169093.16 | -0.68 | $9.3×10^{-4}$ | -0.48 | $1.8×10^{-5}$ |
| 6943 | KLC4 | 0.35 | $9.3×10^{-4}$ | 0.29 | 0.003 |
| 6944 | RANBP1 | 0.37 | $9.3×10^{-4}$ | 0.23 | 0.077 |
| 6945 | F8A1 | 0.63 | $9.3×10^{-4}$ | 0.62 | $1.6×10^{-4}$ |
| 6946 | SLC16A5 | 0.84 | $9.3×10^{-4}$ | 0.48 | $1.3×10^{-4}$ |
| 6947 | SNRPD3 | 0.42 | $9.3×10^{-4}$ | 0.24 | 0.002 |

| Rank | Gene identifier | Versus all log2FC | Versus all q value | Versus healthy log2FC | Versus healthy q value |
| --- | --- | --- | --- | --- | --- |
| 6948 | SPNS1 | 0.45 | $9.3×10^{-4}$ | 0.43 | 0.002 |
| 6949 | ENSG00000262652.1 | 1.87 | $9.3×10^{-4}$ | 2.20 | 0.003 |
| 6950 | GSDMB | 0.86 | $9.3×10^{-4}$ | 1.42 | 0.002 |
| 6951 | ENSG00000233029.3 | 2.29 | $9.3×10^{-4}$ | 2.87 | 0.008 |
| 6952 | HLA-V | 1.62 | $9.3×10^{-4}$ | 2.79 | $4.0×10^{-5}$ |
| 6953 | ENSG00000285886.1 | 1.34 | $9.4×10^{-4}$ | 0.86 | 0.087 |
| 6954 | NIPAL2 | 0.52 | $9.4×10^{-4}$ | 0.21 | 0.021 |
| 6955 | TBX5 | -0.87 | $9.4×10^{-4}$ | -1.21 | $3.0×10^{-6}$ |
| 6956 | ZNF562 | -0.83 | $9.4×10^{-4}$ | -0.23 | 0.061 |
| 6957 | ENSG00000287263.2 | 0.97 | $9.4×10^{-4}$ | 1.40 | $5.0×10^{-7}$ |
| 6958 | AATK | 1.29 | $9.4×10^{-4}$ | 0.81 | 0.108 |
| 6959 | ZNF561-AS1 | 0.58 | $9.4×10^{-4}$ | 0.16 | 0.173 |
| 6960 | HUNK | -1.09 | $9.4×10^{-4}$ | -1.81 | $4.8×10^{-7}$ |
| 6961 | MADD | -0.37 | $9.4×10^{-4}$ | -0.35 | $6.0×10^{-4}$ |
| 6962 | ENSG00000269958.1 | -0.44 | $9.4×10^{-4}$ | -0.56 | 0.002 |
| 6963 | DCK | 0.56 | $9.4×10^{-4}$ | 0.10 | 0.302 |
| 6964 | ZBTB45 | 0.57 | $9.4×10^{-4}$ | 0.20 | 0.079 |
| 6965 | HECW1 | -0.69 | $9.5×10^{-4}$ | -1.07 | $1.2×10^{-4}$ |
| 6966 | MFGE8 | 0.27 | $9.5×10^{-4}$ | 0.31 | 0.002 |
| 6967 | ENSG00000272320.1 | 1.95 | $9.5×10^{-4}$ | 2.43 | 0.008 |
| 6968 | ENSG00000267426.5 | 2.04 | $9.5×10^{-4}$ | 2.18 | 0.04 |
| 6969 | DHCR7 | 0.91 | $9.5×10^{-4}$ | 0.10 | 0.46 |
| 6970 | GLS2 | 2.07 | $9.5×10^{-4}$ | 2.80 | $1.6×10^{-4}$ |
| 6971 | ENSG00000124593.16 | 0.64 | $9.5×10^{-4}$ | 0.59 | $6.1×10^{-4}$ |
| 6972 | PGGHG | 0.74 | $9.5×10^{-4}$ | 0.37 | 0.001 |
| 6973 | SPOUT1 | 0.40 | $9.5×10^{-4}$ | 0.42 | 0.006 |
| 6974 | ERLIN2 | 0.52 | $9.6×10^{-4}$ | 0.18 | 0.007 |
| 6975 | SLC38A6 | -0.42 | $9.6×10^{-4}$ | -0.65 | $6.4×10^{-5}$ |
| 6976 | RANGAP1 | -0.58 | $9.6×10^{-4}$ | -0.24 | 0.007 |
| 6977 | PLEKHM3 | 0.73 | $9.6×10^{-4}$ | 0.31 | 0.041 |
| 6978 | SHROOM4 | -0.99 | $9.7×10^{-4}$ | -0.94 | $5.8×10^{-4}$ |
| 6979 | SH3GL1 | -0.41 | $9.7×10^{-4}$ | -0.73 | $9.2×10^{-8}$ |
| 6980 | BARX1 | -2.40 | $9.7×10^{-4}$ | -0.53 | 0.335 |
| 6981 | MSANTD2 | 0.32 | $9.7×10^{-4}$ | 0.39 | 0.002 |
| 6982 | TUT1 | 0.36 | $9.8×10^{-4}$ | 0.47 | 0.001 |
| 6983 | MTMR4 | -0.60 | $9.8×10^{-4}$ | -0.81 | $3.1×10^{-6}$ |
| 6984 | NSRP1P1 | -1.16 | $9.8×10^{-4}$ | -1.30 | 0.003 |
| 6985 | BACE1-AS | -0.68 | $9.8×10^{-4}$ | -0.86 | $1.2×10^{-4}$ |
| 6986 | SH2D5 | 1.20 | $9.9×10^{-4}$ | 1.83 | $5.5×10^{-7}$ |
| 6987 | HDHD2 | -0.57 | $9.9×10^{-4}$ | -0.33 | 0.103 |
| 6988 | NPIPA3 | -1.95 | $9.9×10^{-4}$ | -1.08 | 0.198 |
| 6989 | CLIC2 | -0.78 | $9.9×10^{-4}$ | -0.33 | 0.06 |
| 6990 | PCM1 | -0.50 | $9.9×10^{-4}$ | -0.69 | $1.3×10^{-5}$ |
| 6991 | PITPNB | -0.59 | $9.9×10^{-4}$ | -0.18 | 0.099 |
| 6992 | SYPL1 | -0.26 | $9.9×10^{-4}$ | -0.34 | $2.0×10^{-4}$ |
| 6993 | MTG1 | -0.47 | $9.9×10^{-4}$ | -0.44 | $2.7×10^{-4}$ |
| 6994 | KLHL41 | 1.25 | $9.9×10^{-4}$ | 0.28 | 0.273 |
| 6995 | ENSG00000289365.1 | 1.15 | $9.9×10^{-4}$ | 1.50 | $1.1×10^{-4}$ |
| 6996 | ATAD5 | -0.84 | $1.0×10^{-3}$ | -1.22 | $5.9×10^{-4}$ |
| 6997 | PACSIN2 | -0.48 | $1.0×10^{-3}$ | -0.42 | $1.1×10^{-4}$ |

| Rank | Gene identifier | Versus all log2FC | Versus all q value | Versus healthy log2FC | Versus healthy q value |
| --- | --- | --- | --- | --- | --- |
| 6998 | ENSG00000279075.1 | 1.78 | $1.0×10^{-3}$ | 2.16 | 0.009 |
| 6999 | PKD1P3 | -0.69 | $1.0×10^{-3}$ | -0.17 | 0.301 |
| 7000 | DCTN4 | -0.31 | 0.001 | -0.15 | 0.035 |
| 7001 | ENSG00000230197.6 | 1.75 | 0.001 | 2.21 | 0.036 |
| 7002 | CDH26 | -1.56 | 0.001 | -2.08 | 0.002 |
| 7003 | CNNM2 | -0.48 | 0.001 | -0.57 | $6.4×10^{-4}$ |
| 7004 | CCNI | -0.36 | 0.001 | -0.53 | $3.8×10^{-6}$ |
| 7005 | PSG5 | 0.58 | 0.001 | 0.92 | $3.9×10^{-5}$ |
| 7006 | DNAJC17 | -0.52 | 0.001 | -0.65 | $2.3×10^{-4}$ |
| 7007 | LINC01978 | -3.00 | 0.001 | -1.06 | 0.199 |
| 7008 | DIPK1A | -0.85 | 0.001 | -0.78 | $1.8×10^{-4}$ |
| 7009 | TMEM30A-DT | 1.04 | 0.001 | 1.27 | 0.002 |
| 7010 | DPAGT1 | 0.38 | 0.001 | 0.28 | 0.013 |
| 7011 | AMDHD2 | -0.86 | 0.001 | -1.34 | $6.6×10^{-6}$ |
| 7012 | PPIAL4G | 2.13 | 0.001 | 2.92 | 0.004 |
| 7013 | S1PR2 | -0.98 | 0.001 | -0.95 | $5.6×10^{-6}$ |
| 7014 | CAMK1D | -0.77 | 0.001 | -1.06 | $1.5×10^{-4}$ |
| 7015 | CD2BP2 | 0.39 | 0.001 | 0.60 | $1.0×10^{-4}$ |
| 7016 | ERP29 | 0.27 | 0.001 | 0.36 | $1.2×10^{-4}$ |
| 7017 | PEX10 | 0.38 | 0.001 | 0.09 | 0.346 |
| 7018 | MCM4 | -0.64 | 0.001 | -1.12 | $4.3×10^{-6}$ |
| 7019 | ALG2 | 0.43 | 0.001 | 0.69 | $1.1×10^{-6}$ |
| 7020 | XKR6 | -0.84 | 0.001 | -0.80 | $6.9×10^{-5}$ |
| 7021 | PIGT | 0.29 | 0.001 | 0.39 | $7.1×10^{-4}$ |
| 7022 | SRP14P2 | 0.44 | 0.001 | 0.46 | 0.021 |
| 7023 | JAG1 | 0.83 | 0.001 | 1.07 | $6.1×10^{-5}$ |
| 7024 | CMTM4 | 0.96 | 0.001 | 0.37 | $2.7×10^{-4}$ |
| 7025 | RNF215 | 0.49 | 0.001 | 0.14 | 0.312 |
| 7026 | MFSD4B | 0.38 | 0.001 | 0.33 | 0.046 |
| 7027 | PROCA1 | 1.02 | 0.001 | 0.94 | 0.001 |
| 7028 | ENSG00000260367.2 | 1.66 | 0.001 | 1.68 | $7.2×10^{-4}$ |
| 7029 | ENSG00000233912.1 | 1.89 | 0.001 | 2.74 | 0.001 |
| 7030 | NOS1AP | 1.36 | 0.001 | 2.89 | $4.7×10^{-4}$ |
| 7031 | GAMT | 0.83 | 0.001 | 0.12 | 0.354 |
| 7032 | H2BW3P | 1.57 | 0.001 | 1.35 | 0.024 |
| 7033 | ZNF44 | -0.82 | 0.001 | -0.21 | 0.171 |
| 7034 | ODC1 | 1.73 | 0.001 | 1.61 | $3.3×10^{-7}$ |
| 7035 | PFDN2 | 0.74 | 0.001 | 1.07 | $3.8×10^{-6}$ |
| 7036 | RNF213 | -1.77 | 0.001 | -1.10 | $2.3×10^{-5}$ |
| 7037 | LRRC37A2 | -0.73 | 0.001 | -0.55 | 0.045 |
| 7038 | CDK20 | 0.76 | 0.001 | 1.33 | $3.0×10^{-6}$ |
| 7039 | ENSG00000260912.1 | 1.29 | 0.001 | 1.44 | $2.4×10^{-4}$ |
| 7040 | ENSG00000237094.12 | -1.09 | 0.001 | -0.13 | 0.776 |
| 7041 | NPIPA1 | -0.51 | 0.001 | -0.12 | 0.189 |
| 7042 | SYVN1 | 0.27 | 0.001 | 0.38 | $3.3×10^{-4}$ |
| 7043 | RPSAP14 | 1.68 | 0.001 | 0.76 | 0.06 |
| 7044 | BRCC3 | -0.30 | 0.001 | -0.41 | 0.001 |
| 7045 | ASAH2B | 1.07 | 0.001 | 1.97 | $1.6×10^{-8}$ |
| 7046 | MELTF-AS1 | 1.17 | 0.001 | 0.71 | 0.034 |
| 7047 | SVEP1 | -0.76 | 0.001 | -0.96 | $2.3×10^{-4}$ |

| Rank | Gene identifier | Versus all log2FC | Versus all q value | Versus healthy log2FC | Versus healthy q value |
| --- | --- | --- | --- | --- | --- |
| 7048 | AR | -0.87 | 0.001 | -1.27 | $8.4×10^{-6}$ |
| 7049 | PCDHA3 | 1.97 | 0.001 | 1.20 | 0.108 |
| 7050 | POLR3F | 0.34 | 0.001 | 0.29 | 0.009 |
| 7051 | NDUFS4 | -0.30 | 0.001 | -0.22 | 0.037 |
| 7052 | HAT1 | -0.34 | 0.001 | -0.50 | $2.0×10^{-5}$ |
| 7053 | PSD2 | 1.68 | 0.001 | 2.00 | 0.005 |
| 7054 | ENSG00000280378.1 | 1.50 | 0.001 | 2.25 | 0.008 |
| 7055 | IL17RB | 1.46 | 0.001 | 1.16 | 0.055 |
| 7056 | ENSG00000258603.5 | 1.53 | 0.001 | 2.79 | $6.4×10^{-4}$ |
| 7057 | MYH15 | 0.83 | 0.001 | 0.34 | 0.136 |
| 7058 | IHO1 | -0.74 | 0.001 | -0.95 | 0.001 |
| 7059 | RRM1-AS1 | 2.18 | 0.001 | 2.43 | 0.009 |
| 7060 | AADAT | 0.74 | 0.001 | 0.13 | 0.29 |
| 7061 | CLK2 | 0.37 | 0.001 | 0.23 | 0.021 |
| 7062 | ENSG00000269403.1 | 1.00 | 0.001 | 1.22 | 0.005 |
| 7063 | HNRNPUL2-BSCL2 | -0.56 | 0.001 | -0.59 | $2.0×10^{-5}$ |
| 7064 | MARK1 | -0.62 | 0.001 | -0.24 | 0.257 |
| 7065 | BTBD8 | -1.08 | 0.001 | -1.50 | $7.7×10^{-5}$ |
| 7066 | RBMX | -0.86 | 0.001 | -1.20 | $8.5×10^{-7}$ |
| 7067 | MARVELD2 | 0.81 | 0.001 | 0.43 | 0.013 |
| 7068 | DCAF6 | -0.54 | 0.001 | -0.90 | $3.9×10^{-6}$ |
| 7069 | STMN1 | 0.59 | 0.001 | 0.18 | 0.062 |
| 7070 | ATAD1 | -0.35 | 0.001 | -0.14 | 0.256 |
| 7071 | ENSG00000287658.1 | 1.84 | 0.001 | 3.01 | $4.1×10^{-4}$ |
| 7072 | CPPED1 | -0.28 | 0.001 | -0.39 | $9.4×10^{-5}$ |
| 7073 | PALB2 | -0.46 | 0.001 | -0.20 | 0.054 |
| 7074 | C14ORF132 | -0.60 | 0.001 | -0.72 | $1.5×10^{-4}$ |
| 7075 | KPNA5 | -0.46 | 0.001 | -0.27 | 0.115 |
| 7076 | SPATA2 | 0.51 | 0.001 | 0.82 | $1.3×10^{-4}$ |
| 7077 | LINC00861 | 1.71 | 0.001 | 2.19 | 0.03 |
| 7078 | FBXO8 | -0.38 | 0.001 | -0.41 | 0.001 |
| 7079 | TM2D3 | 0.32 | 0.001 | 0.36 | 0.002 |
| 7080 | ECE1-AS1 | 1.31 | 0.001 | 1.14 | 0.103 |
| 7081 | GIT2 | -0.48 | 0.001 | -0.68 | $1.2×10^{-4}$ |
| 7082 | ALKBH1 | -0.50 | 0.001 | -0.20 | 0.09 |
| 7083 | PTPRE | -0.93 | 0.001 | -0.51 | 0.007 |
| 7084 | MED19 | 0.30 | 0.001 | 0.25 | 0.087 |
| 7085 | CCDC88B | 1.01 | 0.001 | 0.87 | 0.001 |
| 7086 | HEPACAM2 | 1.75 | 0.001 | 2.73 | $6.8×10^{-5}$ |
| 7087 | ENSG00000276302.1 | 1.93 | 0.001 | 1.21 | 0.205 |
| 7088 | SPATA5L1 | 0.44 | 0.001 | 0.74 | $1.2×10^{-5}$ |
| 7089 | MTND2P28 | 0.58 | 0.001 | 0.68 | $4.1×10^{-4}$ |
| 7090 | PID1 | -1.08 | 0.001 | -0.44 | $6.3×10^{-5}$ |
| 7091 | METTL16 | -0.45 | 0.001 | -0.66 | $9.1×10^{-6}$ |
| 7092 | UBE2L5 | 1.34 | 0.001 | 1.42 | 0.048 |
| 7093 | DYNC1H1 | -0.48 | 0.001 | -0.66 | $7.0×10^{-5}$ |
| 7094 | CDHR3 | -0.54 | 0.001 | -0.81 | $6.3×10^{-5}$ |
| 7095 | ELMOD1 | 1.37 | 0.001 | 2.17 | $1.1×10^{-4}$ |
| 7096 | DCP2 | -0.70 | 0.001 | -0.23 | 0.067 |
| 7097 | PCK2 | 0.88 | 0.001 | 0.81 | 0.002 |

| Rank | Gene identifier | Versus all log2FC | Versus all q value | Versus healthy log2FC | Versus healthy q value |
|---|---|---|---|---|---|
| 7098 | TMCO4 | -0.81 | 0.001 | -0.98 | $2.6×10^{-6}$ |
| 7099 | SUPT6H | -0.26 | 0.001 | -0.15 | 0.042 |
| 7100 | ASB3 | -0.30 | 0.001 | -0.24 | 0.019 |
| 7101 | CYP2G1P | -1.72 | 0.001 | -1.31 | 0.099 |
| 7102 | AMER1 | 0.72 | 0.001 | 1.04 | $1.9×10^{-7}$ |
| 7103 | UQCRHP1 | 1.42 | 0.001 | 1.61 | 0.008 |
| 7104 | ENSG00000280604.1 | -0.87 | 0.001 | -0.38 | 0.307 |
| 7105 | DDIT3 | 1.47 | 0.001 | 2.14 | $5.1×10^{-7}$ |
| 7106 | DGCR2 | -0.40 | 0.001 | -0.52 | $1.5×10^{-6}$ |
| 7107 | PIGS | 0.61 | 0.001 | 0.42 | $5.1×10^{-5}$ |
| 7108 | LINC01315 | 1.83 | 0.001 | 0.17 | 0.67 |
| 7109 | C5 | -0.81 | 0.001 | -1.17 | $1.7×10^{-5}$ |
| 7110 | CNOT6LP1 | 1.80 | 0.001 | 3.43 | $7.9×10^{-4}$ |
| 7111 | RPL31 | 0.28 | 0.001 | 0.37 | $6.9×10^{-4}$ |
| 7112 | LINC01180 | 1.71 | 0.001 | 2.41 | $8.9×10^{-4}$ |
| 7113 | CREB3L2 | -0.91 | 0.001 | -0.79 | $1.2×10^{-4}$ |
| 7114 | ENSG00000260750.7 | 2.31 | 0.001 | 3.58 | $8.4×10^{-5}$ |
| 7115 | SLC4A4 | -0.88 | 0.001 | -0.59 | 0.003 |
| 7116 | ENSG00000287562.1 | 0.62 | 0.001 | 0.81 | 0.022 |
| 7117 | SENP7 | -0.69 | 0.001 | -1.00 | $9.0×10^{-5}$ |
| 7118 | ARHGAP17 | -0.46 | 0.001 | -0.43 | $5.2×10^{-4}$ |
| 7119 | WNK4 | 1.46 | 0.001 | 1.13 | 0.072 |
| 7120 | YTHDF2 | -0.25 | 0.001 | -0.14 | 0.074 |
| 7121 | ITLN2 | 1.39 | 0.001 | 1.17 | 0.222 |
| 7122 | WASF2 | -0.40 | 0.001 | -0.56 | $5.3×10^{-5}$ |
| 7123 | ENSG00000273828.2 | 1.72 | 0.001 | 1.75 | 0.038 |
| 7124 | MMAA | -0.85 | 0.001 | -0.72 | $8.7×10^{-4}$ |
| 7125 | DYNC2I1 | -0.77 | 0.001 | -0.75 | $2.2×10^{-5}$ |
| 7126 | LIN37 | 0.37 | 0.001 | 0.70 | $1.1×10^{-4}$ |
| 7127 | ENSG00000226268.3 | 2.66 | 0.001 | 2.45 | 0.012 |
| 7128 | ENSG00000289046.1 | 1.41 | 0.001 | 1.49 | 0.009 |
| 7129 | ENSG00000288762.1 | 1.79 | 0.001 | 2.02 | 0.002 |
| 7130 | PAIP1 | -0.49 | 0.001 | -0.24 | 0.007 |
| 7131 | H4C14 | 1.06 | 0.001 | 1.84 | $3.2×10^{-7}$ |
| 7132 | NRSN2-AS1 | -0.50 | 0.001 | -0.35 | 0.058 |
| 7133 | MIR100HG | -1.07 | 0.001 | -0.52 | $2.1×10^{-5}$ |
| 7134 | F11R | 1.37 | 0.001 | 1.91 | $1.7×10^{-4}$ |
| 7135 | COX7A2L | 0.47 | 0.001 | 0.32 | 0.002 |
| 7136 | SART1 | -0.28 | 0.001 | -0.19 | 0.018 |
| 7137 | ZNF202 | 0.56 | 0.001 | 0.82 | $7.4×10^{-5}$ |
| 7138 | PDCD6IP-DT | -0.71 | 0.001 | -0.61 | 0.017 |
| 7139 | HNRNPH1 | -0.68 | 0.001 | -0.38 | 0.001 |
| 7140 | PKD2L2 | 1.70 | 0.001 | 2.87 | $3.0×10^{-4}$ |
| 7141 | CEP152 | -0.54 | 0.001 | -0.33 | 0.045 |
| 7142 | TIMM23B | -0.92 | 0.001 | -0.58 | 0.004 |
| 7143 | ME2 | -0.38 | 0.001 | -0.35 | $5.3×10^{-4}$ |
| 7144 | F8 | 0.67 | 0.001 | 0.26 | 0.116 |
| 7145 | ENSG00000228235.1 | 2.05 | 0.001 | 2.56 | 0.003 |
| 7146 | HMBOX1 | -0.39 | 0.001 | -0.20 | 0.173 |
| 7147 | ENSG00000268355.1 | 1.75 | 0.001 | 1.38 | 0.077 |

| Rank | Gene identifier | Versus all log2FC | Versus all q value | Versus healthy log2FC | Versus healthy q value |
| --- | --- | --- | --- | --- | --- |
| 7148 | ENSG00000245213.7 | 0.60 | 0.001 | 0.37 | 0.137 |
| 7149 | ENSG00000253641.6 | -2.11 | 0.001 | -0.30 | 0.79 |
| 7150 | ATP5MK | 0.32 | 0.001 | 0.35 | 0.002 |
| 7151 | KDELR3 | 0.88 | 0.001 | 0.09 | 0.618 |
| 7152 | PIGK | 0.45 | 0.001 | 0.20 | 0.039 |
| 7153 | INTS3 | -0.43 | 0.001 | -0.59 | $2.2×10^{-5}$ |
| 7154 | ENSG00000274292.1 | 1.32 | 0.001 | 1.78 | 0.036 |
| 7155 | SNX14 | -0.58 | 0.001 | -0.76 | $1.0×10^{-5}$ |
| 7156 | RNF183 | 1.85 | 0.001 | 2.21 | 0.017 |
| 7157 | TTPA | 1.87 | 0.001 | 0.35 | 0.678 |
| 7158 | ABL2 | -1.50 | 0.001 | -0.82 | $2.9×10^{-4}$ |
| 7159 | HIVEP2 | -1.35 | 0.001 | -0.58 | $3.5×10^{-4}$ |
| 7160 | COG4 | -0.55 | 0.001 | -0.82 | $4.8×10^{-7}$ |
| 7161 | RGS20 | -0.95 | 0.001 | -0.32 | 0.022 |
| 7162 | ANKRD20A5P | 1.35 | 0.001 | 1.24 | 0.014 |
| 7163 | CARD6 | -0.77 | 0.001 | -0.42 | 0.037 |
| 7164 | ENSG00000225177.6 | 1.18 | 0.001 | 1.20 | $2.2×10^{-4}$ |
| 7165 | STAT2 | -1.55 | 0.001 | -0.88 | $7.1×10^{-5}$ |
| 7166 | DNMT1 | -0.58 | 0.001 | -0.77 | $7.3×10^{-7}$ |
| 7167 | ZC3H3 | -0.51 | 0.001 | -0.25 | 0.013 |
| 7168 | RIN1 | -0.42 | 0.001 | -0.47 | $2.2×10^{-5}$ |
| 7169 | DNAJC4 | 0.52 | 0.001 | 0.24 | 0.017 |
| 7170 | PARK7 | 0.34 | 0.001 | 0.10 | 0.176 |
| 7171 | XRCC6 | -0.26 | 0.001 | -0.35 | $2.3×10^{-5}$ |
| 7172 | SYDE2 | 0.68 | 0.001 | 0.51 | 0.01 |
| 7173 | ENSG00000276931.1 | -1.56 | 0.001 | -1.75 | 0.009 |
| 7174 | CRTC2 | 0.44 | 0.001 | 0.74 | $4.9×10^{-6}$ |
| 7175 | NPHP3-AS1 | 1.79 | 0.001 | 1.36 | 0.132 |
| 7176 | DGKB | -2.58 | 0.001 | -2.26 | $9.3×10^{-4}$ |
| 7177 | ZDHHC1 | 0.56 | 0.001 | 0.25 | 0.032 |
| 7178 | ENSG00000278998.1 | 1.90 | 0.001 | 2.11 | 0.013 |
| 7179 | NBPF10 | -0.80 | 0.001 | -0.51 | 0.002 |
| 7180 | ZSWIM8 | -0.23 | 0.001 | -0.18 | 0.027 |
| 7181 | GPKOW | -0.54 | 0.001 | -0.52 | $3.0×10^{-5}$ |
| 7182 | SLC41A3 | 0.40 | 0.001 | 0.28 | 0.003 |
| 7183 | DPP3-DT | 0.43 | 0.001 | 0.35 | 0.095 |
| 7184 | STIM1 | 0.29 | 0.001 | 0.23 | 0.002 |
| 7185 | SLC40A1 | 1.41 | 0.001 | 0.55 | 0.132 |
| 7186 | PKD1L2 | 1.54 | 0.001 | 0.39 | 0.183 |
| 7187 | DOP1B | -0.59 | 0.001 | -0.84 | $4.9×10^{-5}$ |
| 7188 | TPI1P2 | 0.72 | 0.001 | 0.71 | 0.046 |
| 7189 | CDC20P1 | 1.81 | 0.001 | 0.14 | 0.848 |
| 7190 | ZNF383 | -0.53 | 0.001 | -0.62 | $5.7×10^{-4}$ |
| 7191 | AMMECR1L | 0.44 | 0.001 | 0.65 | $1.6×10^{-7}$ |
| 7192 | ENSG00000274104.1 | 1.17 | 0.001 | 2.13 | 0.001 |
| 7193 | LRRC49 | -0.63 | 0.001 | -0.73 | $4.4×10^{-5}$ |
| 7194 | SINHCAF | 0.91 | 0.001 | 1.58 | $4.2×10^{-6}$ |
| 7195 | RPS4X | 0.50 | 0.001 | 0.17 | 0.029 |
| 7196 | NECAB3 | 0.74 | 0.001 | 0.49 | $3.6×10^{-4}$ |
| 7197 | MIF | 0.43 | 0.001 | 0.48 | 0.012 |

| Rank | Gene identifier | Versus all log2FC | Versus all q value | Versus healthy log2FC | Versus healthy q value |
|---|---|---|---|---|---|
| 7198 | AHDC1 | -0.91 | 0.001 | -1.20 | $2.2×10^{-6}$ |
| 7199 | ENSG00000226659.2 | 1.80 | 0.001 | 2.58 | $4.8×10^{-4}$ |
| 7200 | ENSG00000228137.1 | 1.84 | 0.001 | 2.32 | 0.005 |
| 7201 | RDM1P5 | 1.76 | 0.001 | 1.28 | 0.101 |
| 7202 | DZANK1 | -0.60 | 0.001 | -0.28 | 0.134 |
| 7203 | ENSG00000229694.8 | 1.13 | 0.001 | 1.34 | 0.002 |
| 7204 | PGRMC1 | 0.37 | 0.001 | 0.18 | 0.005 |
| 7205 | HPDL | 1.67 | 0.001 | 1.31 | 0.004 |
| 7206 | SLC1A7 | 1.62 | 0.001 | 1.08 | 0.065 |
| 7207 | WASH7P | 1.32 | 0.001 | 2.19 | 0.015 |
| 7208 | FA2H | 2.34 | 0.001 | 4.33 | $7.5×10^{-6}$ |
| 7209 | KCNK12 | 1.56 | 0.001 | 0.86 | 0.136 |
| 7210 | EIF2B1 | 0.35 | 0.001 | 0.15 | 0.089 |
| 7211 | GMNN | 0.41 | 0.001 | 0.57 | $1.1×10^{-4}$ |
| 7212 | TREX2 | 1.97 | 0.001 | 2.34 | 0.022 |
| 7213 | RAB5C | 0.31 | 0.001 | 0.37 | $1.3×10^{-4}$ |
| 7214 | VPS11-DT | 1.63 | 0.001 | 1.32 | 0.047 |
| 7215 | SDAD1 | -0.53 | 0.001 | -0.21 | 0.021 |
| 7216 | MAP3K4 | -0.59 | 0.001 | -0.78 | $2.4×10^{-4}$ |
| 7217 | ZNF395 | -0.53 | 0.001 | -0.78 | $3.1×10^{-6}$ |
| 7218 | KDM7A-DT | 1.54 | 0.001 | 2.41 | $4.4×10^{-6}$ |
| 7219 | FAM13A | -0.84 | 0.001 | -0.48 | $2.2×10^{-4}$ |
| 7220 | MROH8 | 0.93 | 0.001 | 1.15 | 0.001 |
| 7221 | C14ORF93 | 0.68 | 0.001 | 0.21 | 0.131 |
| 7222 | TMEM250 | 0.44 | 0.001 | 0.15 | 0.103 |
| 7223 | TRIM80P | 1.56 | 0.001 | 1.84 | 0.022 |
| 7224 | NTRK1 | 1.46 | 0.001 | 1.71 | 0.008 |
| 7225 | NUF2 | -0.90 | 0.001 | -1.35 | $5.9×10^{-7}$ |
| 7226 | TNFRSF11B | -1.03 | 0.001 | -0.61 | $2.3×10^{-5}$ |
| 7227 | NLRX1 | 0.74 | 0.001 | 0.25 | 0.016 |
| 7228 | ZNF528 | -0.25 | 0.001 | -0.12 | 0.344 |
| 7229 | ENSG00000259006.1 | -1.86 | 0.001 | -1.32 | 0.185 |
| 7230 | BOLA1 | 0.50 | 0.001 | 0.20 | 0.243 |
| 7231 | ENSG00000287522.1 | 1.46 | 0.001 | 1.90 | 0.023 |
| 7232 | MCM3AP-AS1 | 0.91 | 0.001 | 0.40 | 0.21 |
| 7233 | CDH17 | 1.63 | 0.001 | 1.76 | 0.035 |
| 7234 | PPID | -0.36 | 0.001 | -0.32 | 0.005 |
| 7235 | TCF7 | -0.71 | 0.001 | -1.22 | $9.6×10^{-7}$ |
| 7236 | ZNF783 | 0.37 | 0.001 | 0.62 | $2.5×10^{-5}$ |
| 7237 | EFNA5 | -0.82 | 0.001 | -1.27 | $1.1×10^{-5}$ |
| 7238 | XYLT1 | -0.71 | 0.001 | -0.62 | $6.8×10^{-5}$ |
| 7239 | ENSG00000249240.2 | -2.01 | 0.001 | -1.22 | 0.144 |
| 7240 | PGM3 | -0.40 | 0.001 | -0.43 | $1.3×10^{-4}$ |
| 7241 | CD300C | 1.81 | 0.001 | 1.66 | 0.06 |
| 7242 | LINC02310 | 2.10 | 0.001 | 2.95 | 0.001 |
| 7243 | ENSG00000178715.8 | 0.47 | 0.001 | 0.35 | 0.108 |
| 7244 | FBXL14 | 0.52 | 0.001 | 0.74 | $5.9×10^{-5}$ |
| 7245 | TFPT | -0.33 | 0.001 | -0.22 | 0.122 |
| 7246 | MFAP5 | 0.71 | 0.001 | 0.61 | 0.029 |
| 7247 | PANK2-AS1 | 1.08 | 0.001 | 0.95 | 0.044 |

| Rank | Gene identifier | Versus all log2FC | Versus all q value | Versus healthy log2FC | Versus healthy q value |
| --- | --- | --- | --- | --- | --- |
| 7248 | VPS52 | -0.43 | 0.001 | -0.64 | $1.2×10^{-5}$ |
| 7249 | PRPF18 | -0.37 | 0.001 | -0.47 | $7.2×10^{-4}$ |
| 7250 | SUPT5H | -0.22 | 0.001 | -0.14 | 0.035 |
| 7251 | LRP5L | -0.77 | 0.001 | -0.44 | 0.116 |
| 7252 | NDUFV2P1 | -0.50 | 0.001 | -0.25 | 0.18 |
| 7253 | RAPH1 | -0.73 | 0.001 | -0.57 | 0.007 |
| 7254 | PHC2 | -0.50 | 0.001 | -0.26 | 0.006 |
| 7255 | ENSG00000286695.1 | -1.41 | 0.001 | -0.72 | 0.019 |
| 7256 | ZNF652 | -0.43 | 0.001 | -0.48 | $6.0×10^{-4}$ |
| 7257 | MATN1 | 1.69 | 0.001 | 2.18 | 0.026 |
| 7258 | ALAS1 | 0.58 | 0.001 | 0.77 | $1.5×10^{-6}$ |
| 7259 | TIMM8B | 0.32 | 0.001 | 0.42 | $7.4×10^{-4}$ |
| 7260 | SLFN5 | -1.46 | 0.001 | -0.49 | 0.003 |
| 7261 | FAM90A25P | 2.17 | 0.001 | 3.04 | 0.008 |
| 7262 | SUMO3 | 0.43 | 0.001 | 0.33 | $6.8×10^{-5}$ |
| 7263 | HERC2P3 | 0.51 | 0.001 | 0.60 | $1.7×10^{-4}$ |
| 7264 | ENSG00000274331.1 | 1.50 | 0.001 | 1.79 | 0.017 |
| 7265 | B3GNT6 | 1.61 | 0.001 | 2.26 | 0.002 |
| 7266 | ENSG00000267327.2 | 1.41 | 0.001 | 1.09 | 0.066 |
| 7267 | RBMXL1 | -0.62 | 0.001 | -0.17 | 0.266 |
| 7268 | MCFD2 | 0.32 | 0.001 | 0.56 | $2.2×10^{-6}$ |
| 7269 | TMEM132D | -1.90 | 0.001 | -2.13 | 0.005 |
| 7270 | KRTAP1-5 | 1.18 | 0.001 | 0.81 | 0.097 |
| 7271 | NAT9 | 0.47 | 0.001 | 0.50 | $3.5×10^{-4}$ |
| 7272 | RPL23AP24 | 2.99 | 0.001 | 2.77 | 0.111 |
| 7273 | VCPKMT | 0.72 | 0.001 | 1.17 | $6.9×10^{-6}$ |
| 7274 | NT5C3B | 0.36 | 0.001 | 0.11 | 0.243 |
| 7275 | OLFM1 | 0.75 | 0.001 | 0.14 | 0.23 |
| 7276 | MAP1B | -0.48 | 0.001 | -0.73 | $7.0×10^{-6}$ |
| 7277 | NDUFB6 | 0.34 | 0.001 | 0.21 | 0.016 |
| 7278 | ENSG00000288753.1 | 1.74 | 0.001 | 1.27 | 0.111 |
| 7279 | VRK1 | -0.41 | 0.001 | -0.54 | $4.1×10^{-4}$ |
| 7280 | LRRC36 | 1.91 | 0.001 | 3.47 | $4.6×10^{-6}$ |
| 7281 | ARL4A | 0.81 | 0.001 | 1.21 | $6.4×10^{-7}$ |
| 7282 | PPP1R9A | -1.44 | 0.001 | -1.32 | 0.003 |
| 7283 | ENHO | 1.71 | 0.001 | 0.25 | 0.624 |
| 7284 | ENSG00000205794.4 | 1.66 | 0.001 | 2.26 | 0.003 |
| 7285 | TMEM102 | -0.99 | 0.001 | -0.95 | 0.001 |
| 7286 | NOP2 | 0.82 | 0.001 | 1.39 | $6.0×10^{-5}$ |
| 7287 | ENSG00000286443.1 | 1.72 | 0.001 | 2.01 | 0.006 |
| 7288 | MAML1 | -0.74 | 0.001 | -0.42 | 0.002 |
| 7289 | SLC28A2-AS1 | 1.09 | 0.001 | 1.17 | 0.001 |
| 7290 | AGPAT3 | -0.59 | 0.001 | -0.60 | $2.9×10^{-6}$ |
| 7291 | NAPA-AS1 | 1.34 | 0.001 | 0.43 | 0.177 |
| 7292 | RAD54L | -0.82 | 0.001 | -1.20 | $1.1×10^{-5}$ |
| 7293 | ZFHX4-AS1 | -1.75 | 0.001 | -1.04 | 0.11 |
| 7294 | HNRNPA1 | -0.47 | 0.001 | -0.71 | $1.4×10^{-5}$ |
| 7295 | ENSG00000266783.1 | 1.68 | 0.001 | 3.16 | $2.5×10^{-4}$ |
| 7296 | RTL6 | 0.43 | 0.001 | 0.20 | 0.033 |
| 7297 | SULT1A4 | 1.98 | 0.001 | 2.30 | 0.023 |

| Rank | Gene identifier | Versus all log2FC | Versus all q value | Versus healthy log2FC | Versus healthy q value |
| --- | --- | --- | --- | --- | --- |
| 7298 | ZNF528-AS1 | 0.50 | 0.001 | 0.88 | $1.1×10^{-4}$ |
| 7299 | ADAMTS3 | -0.91 | 0.001 | -0.40 | 0.119 |
| 7300 | EPM2A | 0.48 | 0.001 | 0.78 | $3.0×10^{-4}$ |
| 7301 | RPL19 | 0.25 | 0.001 | 0.19 | 0.039 |
| 7302 | BNIP3L | -0.33 | 0.001 | -0.26 | 0.001 |
| 7303 | ABT1P1 | 1.60 | 0.001 | 1.08 | 0.131 |
| 7304 | ANKRD17-DT | -1.25 | 0.001 | -1.08 | 0.13 |
| 7305 | SLC25A30 | 0.73 | 0.001 | 1.22 | $1.2×10^{-7}$ |
| 7306 | TRIM73 | 0.70 | 0.001 | 1.34 | 0.001 |
| 7307 | ENSG00000212952.6 | 1.63 | 0.001 | 2.02 | 0.002 |
| 7308 | CSTF2T | 0.60 | 0.001 | 0.91 | $6.8×10^{-6}$ |
| 7309 | ENSG00000176593.8 | 0.46 | 0.001 | 0.52 | 0.003 |
| 7310 | ASH2LP3 | 1.56 | 0.001 | 1.87 | 0.061 |
| 7311 | PRSS3 | 0.67 | 0.001 | 0.27 | 0.196 |
| 7312 | NDUFAF5 | -0.39 | 0.001 | -0.29 | 0.06 |
| 7313 | TFB1M | -0.55 | 0.001 | -0.84 | $6.8×10^{-6}$ |
| 7314 | ACTN1-DT | 1.64 | 0.001 | 2.77 | $3.3×10^{-4}$ |
| 7315 | ENSG00000287769.1 | 1.11 | 0.001 | 0.73 | 0.002 |
| 7316 | C1QL1 | 0.63 | 0.001 | 0.59 | 0.033 |
| 7317 | LRCH4 | 0.57 | 0.001 | 0.70 | $6.9×10^{-6}$ |
| 7318 | RAET1E | 0.94 | 0.001 | 1.42 | $3.0×10^{-5}$ |
| 7319 | THAP2 | 1.27 | 0.001 | 1.78 | $8.4×10^{-7}$ |
| 7320 | GASK1B-AS1 | 1.40 | 0.001 | 0.24 | 0.708 |
| 7321 | PCA3 | -1.72 | 0.001 | -1.60 | 0.095 |
| 7322 | ENSG00000231880.2 | 1.75 | 0.001 | 2.57 | 0.004 |
| 7323 | HHLA3 | 0.43 | 0.001 | 0.26 | 0.026 |
| 7324 | LACC1 | 0.45 | 0.001 | 0.65 | $2.3×10^{-6}$ |
| 7325 | MIAT | 1.34 | 0.001 | 1.07 | $4.4×10^{-5}$ |
| 7326 | NBPF20 | -0.49 | 0.001 | -0.57 | 0.013 |
| 7327 | C1QTNF3-AMACR | -3.65 | 0.001 | -3.37 | 0.019 |
| 7328 | ARMCX5-GPRASP2 | -0.54 | 0.001 | -0.68 | $2.4×10^{-4}$ |
| 7329 | ENSG00000286881.1 | 1.68 | 0.001 | 2.23 | 0.004 |
| 7330 | CD101 | 1.72 | 0.001 | 1.50 | 0.074 |
| 7331 | ZSCAN10 | 1.95 | 0.001 | 2.50 | 0.006 |
| 7332 | ATP8B1 | -0.92 | 0.001 | -1.57 | $1.6×10^{-6}$ |
| 7333 | ENSG00000248734.2 | -1.59 | 0.001 | -0.33 | 0.731 |
| 7334 | RNF38 | -0.70 | 0.001 | -0.37 | 0.01 |
| 7335 | LAPTM4B | 0.57 | 0.001 | 0.28 | 0.013 |
| 7336 | PSG4 | 0.65 | 0.001 | 0.92 | $8.6×10^{-6}$ |
| 7337 | ENSG00000267627.5 | 1.43 | 0.001 | 1.85 | 0.005 |
| 7338 | VWA7 | 0.91 | 0.001 | 0.81 | 0.031 |
| 7339 | MTIF2 | -0.39 | 0.001 | -0.67 | $2.1×10^{-5}$ |
| 7340 | ENSG00000225489.8 | 1.85 | 0.001 | 1.72 | 0.053 |
| 7341 | BEX3 | 0.42 | 0.001 | 0.43 | $1.7×10^{-4}$ |
| 7342 | LINC00184 | 2.00 | 0.001 | 2.49 | 0.017 |
| 7343 | MTX2 | -0.34 | 0.001 | -0.43 | $4.0×10^{-4}$ |
| 7344 | C1QTNF1-AS1 | 1.73 | 0.001 | 1.65 | 0.013 |
| 7345 | RPP21 | 0.44 | 0.001 | 0.23 | 0.129 |
| 7346 | ENSG00000284526.1 | 1.40 | 0.002 | 2.35 | 0.001 |
| 7347 | KLHDC10 | -0.35 | 0.002 | -0.30 | 0.015 |

| Rank | Gene identifier | Versus all log2FC | Versus all q value | Versus healthy log2FC | Versus healthy q value |
| --- | --- | --- | --- | --- | --- |
| 7348 | ENSG00000241593.5 | -1.76 | 0.002 | -1.30 | 0.187 |
| 7349 | ZNF611 | -0.41 | 0.002 | -0.35 | 0.058 |
| 7350 | ATG4B | -0.23 | 0.002 | -0.06 | 0.503 |
| 7351 | DENND5A | -0.97 | 0.002 | -0.46 | $3.7×10^{-4}$ |
| 7352 | ENTPD7 | -1.12 | 0.002 | -0.87 | $7.1×10^{-5}$ |
| 7353 | BRI3 | -0.34 | 0.002 | -0.32 | $2.9×10^{-4}$ |
| 7354 | SLC25A38 | 0.39 | 0.002 | 0.47 | $3.0×10^{-4}$ |
| 7355 | SPICE1 | -0.55 | 0.002 | -0.60 | 0.024 |
| 7356 | SLC4A8 | 0.63 | 0.002 | 0.37 | 0.014 |
| 7357 | RELL1 | -0.47 | 0.002 | -0.41 | 0.013 |
| 7358 | ENSG00000206168.1 | 1.30 | 0.002 | 1.38 | 0.087 |
| 7359 | IL11 | 2.08 | 0.002 | 3.65 | $4.0×10^{-5}$ |
| 7360 | ENSG00000274642.1 | -1.64 | 0.002 | -1.62 | 0.034 |
| 7361 | CCNY-AS1 | 0.74 | 0.002 | 0.74 | 0.033 |
| 7362 | OVOL1-AS1 | 1.58 | 0.002 | 2.08 | 0.03 |
| 7363 | NET1 | 0.78 | 0.002 | 1.16 | $5.9×10^{-7}$ |
| 7364 | RHOU | 0.68 | 0.002 | 0.37 | 0.017 |
| 7365 | ZNF354B | -0.47 | 0.002 | -0.35 | 0.06 |
| 7366 | UBE2L3 | -0.27 | 0.002 | -0.19 | 0.005 |
| 7367 | LINC00881 | 1.91 | 0.002 | 1.74 | 0.129 |
| 7368 | ENSG00000257553.1 | 1.53 | 0.002 | 2.11 | 0.005 |
| 7369 | PANK4 | 0.31 | 0.002 | 0.30 | 0.023 |
| 7370 | SHMT2 | 0.84 | 0.002 | 0.85 | $2.1×10^{-5}$ |
| 7371 | ENSG00000254665.1 | 1.51 | 0.002 | 1.46 | 0.044 |
| 7372 | HMGN1 | 0.46 | 0.002 | 0.24 | 0.002 |
| 7373 | ENSG00000287446.1 | 1.70 | 0.002 | 1.95 | 0.04 |
| 7374 | VDAC2 | 0.36 | 0.002 | 0.40 | $6.8×10^{-4}$ |
| 7375 | C11ORF54 | -0.44 | 0.002 | -0.54 | 0.003 |
| 7376 | PFDN4 | 0.32 | 0.002 | 0.27 | 0.063 |
| 7377 | EXTL3-AS1 | 1.11 | 0.002 | 1.36 | 0.007 |
| 7378 | ATP5MC1 | 0.55 | 0.002 | 0.23 | 0.092 |
| 7379 | CENPM | 0.88 | 0.002 | 0.36 | 0.062 |
| 7380 | LNPEP | -0.66 | 0.002 | -0.52 | 0.001 |
| 7381 | ENSG00000259591.2 | 1.93 | 0.002 | 2.42 | 0.001 |
| 7382 | ART5 | 1.48 | 0.002 | 1.09 | 0.026 |
| 7383 | ECHDC3 | 0.84 | 0.002 | 0.10 | 0.654 |
| 7384 | ENSG00000236491.1 | -1.66 | 0.002 | -0.97 | 0.166 |
| 7385 | SOGA3 | -0.92 | 0.002 | -0.57 | 0.03 |
| 7386 | APOC1 | 1.66 | 0.002 | 1.54 | $7.5×10^{-5}$ |
| 7387 | ENSG00000261786.1 | -0.63 | 0.002 | -0.38 | 0.026 |
| 7388 | USF2 | 0.34 | 0.002 | 0.11 | 0.151 |
| 7389 | DCAF5 | -0.86 | 0.002 | -0.70 | $1.4×10^{-4}$ |
| 7390 | XRCC3 | 0.48 | 0.002 | 0.31 | 0.118 |
| 7391 | BIVM | -0.73 | 0.002 | -1.15 | $2.2×10^{-5}$ |
| 7392 | GNPTG | 0.27 | 0.002 | 0.37 | $4.1×10^{-4}$ |
| 7393 | PSMC5 | 0.22 | 0.002 | 0.10 | 0.22 |
| 7394 | ENSG00000288934.1 | 0.92 | 0.002 | 1.66 | $3.4×10^{-4}$ |
| 7395 | ZNF737 | -0.79 | 0.002 | -0.73 | 0.004 |
| 7396 | FAM66A | 1.69 | 0.002 | 1.33 | 0.035 |
| 7397 | TUG1 | -0.32 | 0.002 | -0.17 | 0.166 |

| Rank | Gene identifier | Versus all log2FC | Versus all q value | Versus healthy log2FC | Versus healthy q value |
| --- | --- | --- | --- | --- | --- |
| 7398 | MORC4 | 0.76 | 0.002 | 0.02 | 0.829 |
| 7399 | ENSG00000271714.1 | 1.89 | 0.002 | 2.12 | 0.005 |
| 7400 | ENSG00000257624.1 | 1.47 | 0.002 | 1.34 | 0.11 |
| 7401 | ELOVL2 | 1.65 | 0.002 | 1.55 | 0.004 |
| 7402 | ZNF407-AS1 | 0.35 | 0.002 | 0.43 | 0.025 |
| 7403 | CALM2 | -0.37 | 0.002 | -0.54 | $4.5×10^{-5}$ |
| 7404 | BLCAP | 0.23 | 0.002 | 0.24 | 0.004 |
| 7405 | LINC00630 | -0.75 | 0.002 | -0.80 | 0.007 |
| 7406 | LYPLAL1-AS1 | 1.21 | 0.002 | 1.75 | 0.012 |
| 7407 | NEK11 | -0.94 | 0.002 | -1.53 | $1.3×10^{-5}$ |
| 7408 | RPL5P30 | 1.65 | 0.002 | 1.52 | 0.055 |
| 7409 | CBFA2T3 | -2.01 | 0.002 | -1.56 | 0.007 |
| 7410 | MICOS10 | 0.31 | 0.002 | 0.36 | $6.2×10^{-4}$ |
| 7411 | ENSG00000286011.2 | 1.49 | 0.002 | 1.24 | 0.028 |
| 7412 | ENSG00000253508.1 | 1.77 | 0.002 | 1.28 | 0.162 |
| 7413 | ENSG00000287170.1 | 1.22 | 0.002 | 1.89 | 0.011 |
| 7414 | SIK1B | 1.96 | 0.002 | 2.64 | $4.8×10^{-5}$ |
| 7415 | ENSG00000289198.1 | 1.95 | 0.002 | 2.10 | 0.012 |
| 7416 | EMC7 | 0.58 | 0.002 | 1.00 | $3.1×10^{-7}$ |
| 7417 | KIAA1958 | -0.71 | 0.002 | -0.44 | 0.058 |
| 7418 | ENSG00000247765.2 | 2.01 | 0.002 | 1.24 | 0.178 |
| 7419 | ZSCAN20 | 0.50 | 0.002 | 0.55 | $9.2×10^{-5}$ |
| 7420 | MIDEAS | -0.41 | 0.002 | -0.44 | 0.001 |
| 7421 | RAB11FIP3 | -0.54 | 0.002 | -0.81 | $4.0×10^{-5}$ |
| 7422 | MTERF2 | 0.43 | 0.002 | 0.39 | 0.025 |
| 7423 | NUDT14 | 0.39 | 0.002 | 0.28 | 0.028 |
| 7424 | ENSG00000289100.1 | 0.88 | 0.002 | 0.92 | 0.001 |
| 7425 | RANP8 | 1.80 | 0.002 | 1.71 | 0.048 |
| 7426 | PTPN7 | 1.03 | 0.002 | 1.20 | 0.005 |
| 7427 | TSR3 | 0.37 | 0.002 | 0.09 | 0.502 |
| 7428 | DLEU2 | -0.41 | 0.002 | -0.31 | 0.056 |
| 7429 | OXTR | 0.58 | 0.002 | 0.52 | 0.009 |
| 7430 | GPR155 | 0.59 | 0.002 | 0.55 | $6.3×10^{-5}$ |
| 7431 | PITPNC1 | -0.94 | 0.002 | -0.62 | $4.9×10^{-4}$ |
| 7432 | SUCLG2-AS1 | -0.43 | 0.002 | -0.52 | 0.003 |
| 7433 | ENSG00000261036.2 | -1.90 | 0.002 | -0.59 | 0.287 |
| 7434 | ENSG00000285976.2 | 3.33 | 0.002 | 5.52 | 0.079 |
| 7435 | ENSG00000279489.1 | 1.91 | 0.002 | 1.77 | 0.064 |
| 7436 | FANCM | -0.78 | 0.002 | -0.88 | 0.002 |
| 7437 | NAP1L4P1 | 1.38 | 0.002 | 1.49 | 0.031 |
| 7438 | TRGV5P | 1.78 | 0.002 | 2.02 | 0.025 |
| 7439 | SBDSP1 | 0.61 | 0.002 | 0.52 | $1.0×10^{-3}$ |
| 7440 | ZNF512B | -0.74 | 0.002 | -1.02 | $7.8×10^{-6}$ |
| 7441 | KIF5B | -0.34 | 0.002 | -0.58 | $3.5×10^{-5}$ |
| 7442 | ENSG00000265393.1 | 1.64 | 0.002 | 1.49 | 0.032 |
| 7443 | ANXA13 | 1.68 | 0.002 | 2.12 | 0.009 |
| 7444 | FABP5 | 0.48 | 0.002 | 0.79 | $2.6×10^{-4}$ |
| 7445 | ZNF484 | -0.69 | 0.002 | -0.42 | 0.045 |
| 7446 | NUTM2D | 0.47 | 0.002 | 0.22 | 0.325 |
| 7447 | TENM3 | -0.85 | 0.002 | -1.39 | $4.9×10^{-6}$ |

| Rank | Gene identifier | Versus all log2FC | Versus all q value | Versus healthy log2FC | Versus healthy q value |
| --- | --- | --- | --- | --- | --- |
| 7448 | NOP53 | -0.39 | 0.002 | -0.55 | $9.5×10^{-5}$ |
| 7449 | TIGD6 | 0.59 | 0.002 | 0.59 | $8.0×10^{-4}$ |
| 7450 | ECH1 | 0.53 | 0.002 | 0.06 | 0.565 |
| 7451 | ZBTB21 | 0.69 | 0.002 | 1.18 | $1.6×10^{-7}$ |
| 7452 | CST2 | 1.40 | 0.002 | 2.77 | $5.5×10^{-4}$ |
| 7453 | KBTBD11 | 1.25 | 0.002 | 0.96 | $1.4×10^{-4}$ |
| 7454 | TOB1-AS1 | 1.03 | 0.002 | 0.73 | 0.032 |
| 7455 | INGX | 1.50 | 0.002 | 3.00 | $1.4×10^{-4}$ |
| 7456 | ENSG00000286251.2 | -1.77 | 0.002 | -0.89 | 0.112 |
| 7457 | CT55 | -1.65 | 0.002 | -1.49 | 0.057 |
| 7458 | MAPK1IP1L | -0.40 | 0.002 | -0.15 | 0.142 |
| 7459 | MZF1-AS1 | 0.80 | 0.002 | 1.14 | $3.3×10^{-4}$ |
| 7460 | ISY1 | -0.31 | 0.002 | -0.45 | $2.2×10^{-4}$ |
| 7461 | DGAT1 | 0.39 | 0.002 | 0.35 | 0.003 |
| 7462 | ZFP30 | -0.42 | 0.002 | -0.45 | 0.002 |
| 7463 | VDR | 0.70 | 0.002 | 0.73 | $1.5×10^{-5}$ |
| 7464 | DZIP1L | -1.04 | 0.002 | -0.90 | $3.9×10^{-4}$ |
| 7465 | HDAC1 | 0.51 | 0.002 | 0.17 | 0.026 |
| 7466 | ZMIZ1 | -0.63 | 0.002 | -0.86 | $2.2×10^{-5}$ |
| 7467 | SF3A1 | -0.43 | 0.002 | -0.31 | $6.5×10^{-5}$ |
| 7468 | ENTPD3-AS1 | -0.64 | 0.002 | -0.87 | $1.5×10^{-4}$ |
| 7469 | NASP | -0.83 | 0.002 | -0.25 | 0.008 |
| 7470 | ENSG00000233223.4 | 0.67 | 0.002 | 0.21 | 0.216 |
| 7471 | PSCA | 1.68 | 0.002 | 1.32 | 0.011 |
| 7472 | TLR10 | 2.06 | 0.002 | 3.04 | 0.001 |
| 7473 | SARAF | 0.25 | 0.002 | 0.26 | 0.005 |
| 7474 | ENSG00000289520.1 | 0.84 | 0.002 | 0.77 | 0.034 |
| 7475 | ZNF208 | -0.97 | 0.002 | -0.75 | 0.131 |
| 7476 | CYB561 | 0.49 | 0.002 | 0.27 | 0.07 |
| 7477 | TIMM13 | 0.24 | 0.002 | 0.19 | 0.054 |
| 7478 | GOLGA2 | -0.31 | 0.002 | -0.47 | $2.6×10^{-5}$ |
| 7479 | RALGPS2-AS1 | 1.36 | 0.002 | 0.66 | 0.159 |
| 7480 | SPATS2 | -0.38 | 0.002 | -0.56 | $1.9×10^{-5}$ |
| 7481 | TIMM17A | 0.55 | 0.002 | 0.65 | $3.9×10^{-6}$ |
| 7482 | HAO2 | 1.77 | 0.002 | 1.50 | 0.051 |
| 7483 | SNX13 | -0.45 | 0.002 | -0.69 | $6.7×10^{-4}$ |
| 7484 | MORF4L1P1 | -1.52 | 0.002 | -1.92 | 0.008 |
| 7485 | ENSG00000243304.3 | 1.51 | 0.002 | 1.76 | 0.039 |
| 7486 | CCDC167 | 0.93 | 0.002 | 0.30 | 0.03 |
| 7487 | SUCNR1 | 1.94 | 0.002 | 2.84 | 0.001 |
| 7488 | ANKRD11 | -0.40 | 0.002 | -0.46 | $7.4×10^{-6}$ |
| 7489 | ODAD4 | -0.69 | 0.002 | -0.64 | 0.039 |
| 7490 | NUDCD1 | -1.56 | 0.002 | -0.52 | 0.003 |
| 7491 | ENSG00000262877.5 | 0.93 | 0.002 | 1.62 | $6.9×10^{-4}$ |
| 7492 | KMT5A | -0.50 | 0.002 | -0.89 | $2.7×10^{-6}$ |
| 7493 | ENSG00000260784.1 | -1.52 | 0.002 | -0.86 | 0.174 |
| 7494 | TRPC2 | 2.11 | 0.002 | 2.96 | $6.9×10^{-4}$ |
| 7495 | CCDC200 | 1.84 | 0.002 | 2.31 | $5.5×10^{-4}$ |
| 7496 | NFE2L1 | 0.28 | 0.002 | 0.37 | $1.7×10^{-5}$ |
| 7497 | GMPPA | 0.40 | 0.002 | 0.26 | 0.029 |

| Rank | Gene identifier | Versus all log2FC | Versus all q value | Versus healthy log2FC | Versus healthy q value |
| --- | --- | --- | --- | --- | --- |
| 7498 | ZNF665 | -0.75 | 0.002 | -0.64 | 0.004 |
| 7499 | ESRP2 | 1.90 | 0.002 | 1.98 | 0.022 |
| 7500 | NOVA1 | -0.63 | 0.002 | -1.02 | $1.3×10^{-5}$ |
| 7501 | SBNO1 | -0.49 | 0.002 | -0.66 | $1.3×10^{-5}$ |
| 7502 | TLCD4-RWDD3 | 1.28 | 0.002 | 1.49 | 0.027 |
| 7503 | TRAM2 | -0.69 | 0.002 | -1.14 | $4.2×10^{-6}$ |
| 7504 | DYNC2I2 | 0.69 | 0.002 | 0.03 | 0.806 |
| 7505 | ENSG00000276334.1 | -0.82 | 0.002 | -1.01 | 0.009 |
| 7506 | TOP2A | -0.87 | 0.002 | -1.51 | $5.9×10^{-7}$ |
| 7507 | PTPN6 | 2.06 | 0.002 | 3.15 | 0.002 |
| 7508 | FBXO30-DT | -0.45 | 0.002 | -0.32 | 0.081 |
| 7509 | ENSG00000225886.3 | 1.68 | 0.002 | 1.89 | 0.043 |
| 7510 | SUPT16HP1 | 0.64 | 0.002 | 0.85 | 0.006 |
| 7511 | USP2 | 1.03 | 0.002 | 1.80 | $3.2×10^{-5}$ |
| 7512 | NAGPA | 0.43 | 0.002 | 0.25 | 0.009 |
| 7513 | COX10 | -0.53 | 0.002 | -0.18 | 0.115 |
| 7514 | ENSG00000213542.3 | 1.96 | 0.002 | 0.97 | 0.283 |
| 7515 | ENSG00000274378.1 | 1.80 | 0.002 | 1.66 | 0.056 |
| 7516 | BRPF3 | 0.41 | 0.002 | 0.64 | $7.9×10^{-7}$ |
| 7517 | WDR55 | 0.42 | 0.002 | 0.61 | $1.1×10^{-5}$ |
| 7518 | ENSG00000227486.3 | -1.08 | 0.002 | -0.66 | 0.313 |
| 7519 | CHMP1B | 1.26 | 0.002 | 1.82 | $1.0×10^{-7}$ |
| 7520 | PPEF2 | 1.76 | 0.002 | 2.83 | $4.1×10^{-4}$ |
| 7521 | RAD51AP1 | -0.79 | 0.002 | -1.08 | $6.9×10^{-5}$ |
| 7522 | NBPF15 | -0.33 | 0.002 | -0.33 | 0.003 |
| 7523 | H2BC7 | 1.64 | 0.002 | 1.40 | 0.019 |
| 7524 | C8ORF44 | -0.73 | 0.002 | -0.13 | 0.752 |
| 7525 | ATG16L1 | -0.27 | 0.002 | -0.24 | 0.023 |
| 7526 | NMRAL2P | -1.60 | 0.002 | -0.80 | 0.008 |
| 7527 | SLC35A1 | -0.55 | 0.002 | -0.81 | $8.4×10^{-5}$ |
| 7528 | STK25 | 0.44 | 0.002 | 0.17 | 0.025 |
| 7529 | ENSG00000288906.1 | 1.27 | 0.002 | 2.07 | 0.012 |
| 7530 | POLR3H | 0.53 | 0.002 | 0.28 | 0.004 |
| 7531 | ENSG00000254419.1 | 1.37 | 0.002 | 1.12 | 0.08 |
| 7532 | RAB31 | -0.40 | 0.002 | -0.30 | 0.075 |
| 7533 | SEL1L | -0.44 | 0.002 | -0.38 | 0.001 |
| 7534 | CAMK2B | 1.89 | 0.002 | 1.84 | 0.047 |
| 7535 | ATP6V1G1 | 0.55 | 0.002 | 0.86 | $5.3×10^{-6}$ |
| 7536 | AIFM3 | 1.11 | 0.002 | 1.13 | 0.007 |
| 7537 | ENSG00000279148.1 | -0.76 | 0.002 | -0.97 | 0.002 |
| 7538 | ENSG00000280138.1 | 0.76 | 0.002 | 1.10 | 0.003 |
| 7539 | BICD2 | 0.45 | 0.002 | 0.22 | 0.003 |
| 7540 | DIPK2A | 0.51 | 0.002 | 0.48 | $1.9×10^{-4}$ |
| 7541 | ENSG00000247324.2 | 1.70 | 0.002 | 2.21 | 0.004 |
| 7542 | HDAC7 | -0.79 | 0.002 | -0.90 | $1.8×10^{-6}$ |
| 7543 | SPIRE1 | -0.58 | 0.002 | -0.59 | $3.4×10^{-4}$ |
| 7544 | ENSG00000284830.1 | 1.84 | 0.002 | 1.93 | 0.038 |
| 7545 | WDR76 | -0.77 | 0.002 | -1.47 | $5.3×10^{-6}$ |
| 7546 | C9ORF50 | 1.33 | 0.002 | 2.65 | $5.5×10^{-4}$ |
| 7547 | ARHGDIA | 0.39 | 0.002 | 0.18 | 0.039 |

| Rank | Gene identifier | Versus all log2FC | Versus all q value | Versus healthy log2FC | Versus healthy q value |
| --- | --- | --- | --- | --- | --- |
| 7548 | UOX | 1.72 | 0.002 | 1.94 | 0.005 |
| 7549 | SLF2 | -0.52 | 0.002 | -0.76 | $1.1×10^{-4}$ |
| 7550 | ENSG00000289173.1 | 1.70 | 0.002 | 1.29 | 0.166 |
| 7551 | MOCS3 | 0.46 | 0.002 | 0.65 | $4.0×10^{-4}$ |
| 7552 | F8A2 | 0.74 | 0.002 | 0.72 | $2.2×10^{-6}$ |
| 7553 | CDKN2B-AS1 | -0.79 | 0.002 | -0.61 | 0.022 |
| 7554 | ANKRD18B | 1.46 | 0.002 | 1.65 | 0.014 |
| 7555 | ENSG00000286951.1 | 1.71 | 0.002 | 1.89 | 0.074 |
| 7556 | FAM178B | 1.81 | 0.002 | 1.13 | 0.171 |
| 7557 | HPN | 1.73 | 0.002 | 1.62 | 0.035 |
| 7558 | FMO5 | -0.93 | 0.002 | -1.21 | 0.001 |
| 7559 | ARL3 | 0.45 | 0.002 | 0.14 | 0.103 |
| 7560 | TSFM | -0.48 | 0.002 | -0.34 | 0.022 |
| 7561 | TLN1 | -0.23 | 0.002 | -0.29 | $1.6×10^{-4}$ |
| 7562 | TST | 0.49 | 0.002 | 0.38 | 0.02 |
| 7563 | DFFB | -0.90 | 0.002 | -0.86 | $1.3×10^{-4}$ |
| 7564 | ENSG00000224621.1 | 1.48 | 0.002 | 1.51 | 0.031 |
| 7565 | ENSG00000286957.1 | 1.43 | 0.002 | 1.02 | 0.245 |
| 7566 | ENSG00000232325.4 | 1.71 | 0.002 | 0.75 | 0.381 |
| 7567 | WDFY1 | -0.48 | 0.002 | -0.18 | 0.168 |
| 7568 | SH2D4A | -0.76 | 0.002 | -0.13 | 0.483 |
| 7569 | DINOL | 2.02 | 0.002 | 2.65 | 0.002 |
| 7570 | ENSG00000236990.1 | 1.87 | 0.002 | 3.07 | $1.0×10^{-4}$ |
| 7571 | GGACT | 0.53 | 0.002 | 0.29 | 0.018 |
| 7572 | STAC | 1.20 | 0.002 | 0.12 | 0.347 |
| 7573 | ENSG00000269886.1 | 1.76 | 0.002 | 1.84 | 0.027 |
| 7574 | ADPRHL1 | 1.11 | 0.002 | 1.56 | $1.0×10^{-7}$ |
| 7575 | ENSG00000262420.3 | 1.51 | 0.002 | 0.84 | 0.308 |
| 7576 | PDP1 | 0.31 | 0.002 | 0.45 | $5.9×10^{-5}$ |
| 7577 | AP4B1-AS1 | 1.55 | 0.002 | 2.36 | $7.3×10^{-4}$ |
| 7578 | SFTA1P | 1.75 | 0.002 | 1.03 | 0.228 |
| 7579 | RNF19A | -0.63 | 0.002 | -0.47 | 0.012 |
| 7580 | LINC01444 | 1.96 | 0.002 | 2.93 | $8.6×10^{-4}$ |
| 7581 | RAD51D | -0.62 | 0.002 | -1.00 | $6.9×10^{-5}$ |
| 7582 | ENSG00000277373.1 | 1.49 | 0.002 | 1.51 | 0.046 |
| 7583 | GTF2IRD1 | -0.73 | 0.002 | -0.71 | $2.5×10^{-5}$ |
| 7584 | ZKSCAN8P2 | 1.48 | 0.002 | 1.72 | 0.068 |
| 7585 | LASTR | 0.88 | 0.002 | 0.39 | 0.216 |
| 7586 | ENSG00000274678.1 | 1.78 | 0.002 | 2.07 | 0.004 |
| 7587 | SYMPK | -0.35 | 0.002 | -0.25 | 0.002 |
| 7588 | FANK1 | -0.75 | 0.002 | -0.40 | 0.301 |
| 7589 | FGF1 | 1.03 | 0.002 | 1.52 | $1.2×10^{-6}$ |
| 7590 | KYNUP3 | 1.29 | 0.002 | 1.48 | 0.121 |
| 7591 | CLDN11 | -1.18 | 0.002 | -1.98 | $2.3×10^{-6}$ |
| 7592 | DDX31 | -0.62 | 0.002 | -0.50 | $8.6×10^{-4}$ |
| 7593 | RFNG | 0.33 | 0.002 | 0.08 | 0.517 |
| 7594 | STK36 | -0.43 | 0.002 | -0.54 | $2.4×10^{-4}$ |
| 7595 | NPIPA9 | -0.55 | 0.002 | -0.23 | 0.06 |
| 7596 | ENSG00000260907.1 | 1.79 | 0.002 | 2.18 | 0.008 |
| 7597 | DVL1 | -0.40 | 0.002 | -0.62 | $4.9×10^{-7}$ |

| Rank | Gene identifier | Versus all log2FC | Versus all q value | Versus healthy log2FC | Versus healthy q value |
| --- | --- | --- | --- | --- | --- |
| 7598 | CDK5RAP1 | -0.37 | 0.002 | -0.18 | 0.094 |
| 7599 | PPP3R1 | -0.39 | 0.002 | -0.38 | $6.9×10^{-4}$ |
| 7600 | ENSG00000279881.1 | 0.86 | 0.002 | 0.63 | 0.077 |
| 7601 | ENSG00000259772.7 | 1.82 | 0.002 | 1.52 | 0.122 |
| 7602 | AHCY | 0.56 | 0.002 | 0.12 | 0.091 |
| 7603 | ENSG00000287188.1 | -3.24 | 0.002 | -1.74 | 0.096 |
| 7604 | SPCS3 | 0.24 | 0.002 | 0.36 | $2.3×10^{-5}$ |
| 7605 | CCDC74A | 0.93 | 0.002 | 0.28 | 0.07 |
| 7606 | LINC02268 | 0.87 | 0.002 | 0.76 | 0.006 |
| 7607 | QSER1 | -0.38 | 0.002 | -0.41 | 0.006 |
| 7608 | LRRC56 | 0.56 | 0.002 | 0.47 | 0.063 |
| 7609 | ENSG00000279277.2 | 1.11 | 0.002 | 1.41 | $2.5×10^{-4}$ |
| 7610 | FOCAD | -0.62 | 0.002 | -1.06 | $4.7×10^{-6}$ |
| 7611 | ENSG00000249602.1 | 1.70 | 0.002 | 1.68 | 0.016 |
| 7612 | ZNF710 | -0.88 | 0.002 | -0.38 | $4.5×10^{-4}$ |
| 7613 | GAS1RR | 1.33 | 0.002 | 0.03 | 0.905 |
| 7614 | KIAA0586 | -0.79 | 0.002 | -0.96 | $2.5×10^{-5}$ |
| 7615 | TPM2 | 0.43 | 0.002 | 0.24 | 0.066 |
| 7616 | RNF44 | 0.54 | 0.002 | 0.99 | $1.6×10^{-7}$ |
| 7617 | LINC00920 | 1.72 | 0.002 | 2.52 | 0.001 |
| 7618 | ENSG00000280302.1 | 1.69 | 0.002 | 2.18 | 0.013 |
| 7619 | ZNHIT1 | 0.31 | 0.002 | 0.12 | 0.275 |
| 7620 | ENSG00000261324.2 | 1.13 | 0.002 | 2.59 | $9.1×10^{-5}$ |
| 7621 | ENSG00000274248.1 | 1.16 | 0.002 | 1.60 | 0.001 |
| 7622 | ENSG00000260855.1 | 1.09 | 0.002 | 0.86 | 0.027 |
| 7623 | PDXK | -0.25 | 0.002 | -0.33 | $5.2×10^{-5}$ |
| 7624 | COX7A1 | 0.54 | 0.002 | 0.31 | 0.025 |
| 7625 | PIH1D2 | -0.63 | 0.002 | -0.42 | 0.078 |
| 7626 | DENND2D | -1.32 | 0.002 | -0.41 | 0.08 |
| 7627 | ENSG00000273402.1 | 1.46 | 0.002 | 1.69 | 0.04 |
| 7628 | ENSG00000213062.5 | 1.37 | 0.002 | 1.71 | $1.9×10^{-4}$ |
| 7629 | ENSG00000276278.1 | 0.74 | 0.002 | 0.25 | 0.399 |
| 7630 | IGHEP2 | -2.01 | 0.002 | -0.95 | 0.227 |
| 7631 | ENSG00000286952.1 | 1.90 | 0.002 | 1.90 | 0.088 |
| 7632 | PPP6C | -0.28 | 0.002 | -0.25 | 0.004 |
| 7633 | ENSG00000273951.1 | -1.53 | 0.002 | -1.99 | 0.005 |
| 7634 | TCF7L1 | -1.26 | 0.002 | -1.72 | $3.5×10^{-7}$ |
| 7635 | ACBD7 | 1.08 | 0.002 | 0.93 | 0.012 |
| 7636 | RBM12B | -0.56 | 0.002 | -0.70 | $5.5×10^{-4}$ |
| 7637 | NCKIPSD | 0.54 | 0.002 | 0.35 | $5.1×10^{-4}$ |
| 7638 | CNIH3 | -0.83 | 0.002 | -1.32 | $3.7×10^{-8}$ |
| 7639 | PCGF5 | -1.12 | 0.002 | -0.42 | $4.2×10^{-5}$ |
| 7640 | CCDC153 | 1.11 | 0.002 | 0.77 | 0.061 |
| 7641 | KITLG | -0.68 | 0.002 | -0.88 | $2.7×10^{-7}$ |
| 7642 | STAT6 | -0.82 | 0.002 | -0.57 | $5.6×10^{-5}$ |
| 7643 | ERBIN-DT | 1.25 | 0.002 | 2.24 | 0.006 |
| 7644 | EPB41L5 | -0.52 | 0.002 | -0.55 | 0.002 |
| 7645 | PDE7A-DT | 1.83 | 0.002 | 2.72 | $3.4×10^{-4}$ |
| 7646 | APOA1 | 1.50 | 0.002 | 0.90 | 0.084 |
| 7647 | NPIPB4 | -0.87 | 0.002 | -0.30 | 0.301 |

| Rank | Gene identifier | Versus all log2FC | Versus all q value | Versus healthy log2FC | Versus healthy q value |
| --- | --- | --- | --- | --- | --- |
| 7648 | LINC02886 | 1.87 | 0.002 | 2.04 | 0.009 |
| 7649 | PMP22 | -0.63 | 0.002 | -0.87 | $8.8×10^{-5}$ |
| 7650 | MKLN1-AS | 0.70 | 0.002 | 0.67 | $8.3×10^{-4}$ |
| 7651 | RPL31P52 | 1.49 | 0.002 | 2.21 | $4.7×10^{-4}$ |
| 7652 | ENSG00000278126.1 | -1.32 | 0.002 | -1.22 | 0.023 |
| 7653 | PRKN | -1.19 | 0.002 | -1.83 | $3.0×10^{-4}$ |
| 7654 | XPNPEP2 | 0.80 | 0.002 | 0.51 | 0.084 |
| 7655 | ENSG00000289218.1 | 1.63 | 0.002 | 2.21 | 0.004 |
| 7656 | ENSG00000273456.1 | 1.34 | 0.002 | 0.83 | 0.029 |
| 7657 | UGGT2 | 0.33 | 0.002 | 0.30 | 0.001 |
| 7658 | TMEM232 | -1.02 | 0.002 | -1.11 | 0.005 |
| 7659 | LINC02610 | 1.60 | 0.002 | 1.64 | 0.052 |
| 7660 | ENSG00000289405.1 | -1.92 | 0.002 | -1.00 | 0.281 |
| 7661 | ENSG00000286017.1 | 1.41 | 0.002 | 0.86 | 0.037 |
| 7662 | PELO | 0.34 | 0.002 | 0.50 | $2.7×10^{-4}$ |
| 7663 | EPGN | 1.60 | 0.002 | 2.02 | $2.8×10^{-5}$ |
| 7664 | SLC39A13 | 0.27 | 0.002 | 0.09 | 0.261 |
| 7665 | PTX3 | -1.28 | 0.002 | -0.60 | $8.8×10^{-5}$ |
| 7666 | RAD23A | 0.20 | 0.002 | 0.13 | 0.07 |
| 7667 | FAM210B | 0.43 | 0.002 | 0.33 | $9.3×10^{-4}$ |
| 7668 | COPS6 | 0.28 | 0.002 | 0.01 | 0.888 |
| 7669 | ENSG00000260190.1 | -1.68 | 0.002 | -1.76 | 0.064 |
| 7670 | TCEA1P4 | 1.86 | 0.002 | 1.95 | 0.022 |
| 7671 | SNX25P1 | 1.73 | 0.002 | 1.16 | 0.088 |
| 7672 | EDN2 | 2.09 | 0.002 | 2.25 | 0.021 |
| 7673 | PRICKLE1 | -0.52 | 0.002 | -0.58 | 0.003 |
| 7674 | FKBP1A | 0.23 | 0.002 | 0.25 | $1.2×10^{-4}$ |
| 7675 | LYSMD4 | 0.54 | 0.002 | 0.41 | 0.004 |
| 7676 | SERHL | 0.93 | 0.002 | 0.51 | 0.18 |
| 7677 | TCAF2 | -0.89 | 0.002 | -0.68 | $7.3×10^{-4}$ |
| 7678 | SGO2 | -0.49 | 0.002 | -0.76 | $7.0×10^{-6}$ |
| 7679 | ZDHHC13 | -0.56 | 0.002 | -0.57 | $5.9×10^{-4}$ |
| 7680 | TNFAIP1 | 0.31 | 0.002 | 0.41 | $3.2×10^{-5}$ |
| 7681 | FTCDNL1 | 0.91 | 0.002 | 0.17 | 0.513 |
| 7682 | CDK10 | 0.27 | 0.002 | 0.22 | 0.034 |
| 7683 | FAM90A1 | 1.32 | 0.002 | 2.30 | 0.004 |
| 7684 | ZNF558 | -0.44 | 0.002 | -0.52 | $1.5×10^{-4}$ |
| 7685 | ZNRD1ASP | 0.36 | 0.002 | 0.44 | 0.004 |
| 7686 | CACNA1D | 1.26 | 0.002 | 0.53 | 0.21 |
| 7687 | COL25A1 | 1.72 | 0.002 | 2.23 | 0.018 |
| 7688 | ENSG00000260163.1 | 1.65 | 0.002 | 2.16 | 0.01 |
| 7689 | ENSG00000272321.1 | 2.01 | 0.002 | 0.35 | 0.635 |
| 7690 | ACIN1 | 0.31 | 0.002 | 0.57 | $7.3×10^{-7}$ |
| 7691 | OSGEP | 0.50 | 0.002 | 0.12 | 0.267 |
| 7692 | ZNF33B | -0.74 | 0.002 | -0.77 | $7.8×10^{-4}$ |
| 7693 | SMG1P1 | -1.17 | 0.002 | -0.62 | 0.158 |
| 7694 | TMEM251 | 0.96 | 0.002 | 1.19 | $1.6×10^{-6}$ |
| 7695 | INCA1 | 0.89 | 0.002 | 1.32 | $8.2×10^{-4}$ |
| 7696 | ENSG00000280149.1 | 0.94 | 0.002 | 1.09 | 0.022 |
| 7697 | GOLGA8N | 0.81 | 0.002 | 0.51 | 0.018 |

| Rank | Gene identifier | Versus all log2FC | Versus all q value | Versus healthy log2FC | Versus healthy q value |
| --- | --- | --- | --- | --- | --- |
| 7698 | NKRF | 0.36 | 0.002 | 0.41 | 0.001 |
| 7699 | GAL3ST4 | 1.28 | 0.002 | 1.29 | $2.0×10^{-8}$ |
| 7700 | MIR221 | -1.75 | 0.002 | -1.28 | 0.126 |
| 7701 | CREBRF | -0.97 | 0.002 | -0.36 | 0.023 |
| 7702 | CDIPTOSP | 1.54 | 0.002 | 0.88 | 0.185 |
| 7703 | ZNF714 | -0.52 | 0.002 | -0.73 | $3.5×10^{-4}$ |
| 7704 | EFCAB13 | -0.52 | 0.002 | -0.28 | 0.23 |
| 7705 | MT-ND2 | 0.57 | 0.002 | 0.53 | 0.005 |
| 7706 | ENSG00000268543.1 | 1.19 | 0.002 | 1.62 | 0.007 |
| 7707 | RASD1 | 0.98 | 0.002 | 1.50 | $2.8×10^{-5}$ |
| 7708 | CALM1 | 0.26 | 0.002 | 0.07 | 0.241 |
| 7709 | ELOVL1 | 0.29 | 0.002 | 0.12 | 0.151 |
| 7710 | SRPRB | 0.48 | 0.002 | 0.67 | $5.6×10^{-4}$ |
| 7711 | STAB1 | 1.65 | 0.002 | 2.47 | 0.013 |
| 7712 | ATG13 | -0.21 | 0.002 | -0.13 | 0.032 |
| 7713 | CFAP298 | 0.27 | 0.002 | 0.28 | 0.005 |
| 7714 | HIF1AN | -0.22 | 0.002 | -0.17 | 0.102 |
| 7715 | ATOX1 | 0.43 | 0.002 | 0.78 | $1.9×10^{-5}$ |
| 7716 | TOP3B | 0.38 | 0.002 | 0.52 | 0.004 |
| 7717 | ZBTB11 | 0.29 | 0.002 | 0.35 | $4.1×10^{-4}$ |
| 7718 | GPR39 | -1.55 | 0.002 | -1.02 | 0.001 |
| 7719 | LGALS8-AS1 | 1.51 | 0.002 | 1.77 | 0.014 |
| 7720 | VWA3A | 1.75 | 0.002 | 1.81 | 0.066 |
| 7721 | H2BU1 | 0.91 | 0.002 | 0.91 | 0.028 |
| 7722 | ENSG00000272799.1 | 1.88 | 0.002 | 2.23 | 0.009 |
| 7723 | GOLGA6L9 | 0.57 | 0.002 | 0.62 | 0.029 |
| 7724 | LRRN4 | -1.54 | 0.002 | -1.49 | 0.017 |
| 7725 | LINC00652 | 1.66 | 0.002 | 1.17 | 0.177 |
| 7726 | ENSG00000253688.2 | 1.65 | 0.002 | 2.18 | 0.006 |
| 7727 | ST7-AS1 | 1.04 | 0.002 | 2.35 | $1.2×10^{-5}$ |
| 7728 | ENSG00000279048.1 | 1.35 | 0.002 | 2.11 | 0.006 |
| 7729 | NOC4L | 0.32 | 0.002 | 0.39 | 0.011 |
| 7730 | KMT2D | -0.33 | 0.002 | -0.23 | 0.116 |
| 7731 | CLN5 | 0.46 | 0.002 | 0.54 | $3.2×10^{-6}$ |
| 7732 | RIPK4 | 1.42 | 0.002 | 1.56 | $2.3×10^{-4}$ |
| 7733 | TCFL5 | 0.64 | 0.002 | 0.14 | 0.149 |
| 7734 | LDLRAD4 | 1.77 | 0.002 | 2.76 | 0.002 |
| 7735 | APOBEC3C | 1.03 | 0.002 | 0.87 | $3.0×10^{-7}$ |
| 7736 | UBTF | -0.43 | 0.002 | -0.63 | 0.001 |
| 7737 | HLA-DMB | 1.92 | 0.002 | 2.62 | 0.015 |
| 7738 | HIC2 | 0.62 | 0.002 | 0.71 | $8.2×10^{-5}$ |
| 7739 | GSTA3 | 1.47 | 0.002 | 1.85 | 0.003 |
| 7740 | DTD2 | -0.52 | 0.002 | -0.79 | $1.7×10^{-4}$ |
| 7741 | PYGO1 | 0.56 | 0.002 | 0.11 | 0.452 |
| 7742 | BID | -0.78 | 0.002 | -0.45 | 0.004 |
| 7743 | LDHD | 1.55 | 0.002 | 0.16 | 0.567 |
| 7744 | GALC | 0.54 | 0.002 | 0.20 | 0.043 |
| 7745 | ENSG00000288585.1 | -1.21 | 0.002 | -0.43 | 0.405 |
| 7746 | ENSG00000223669.1 | 1.54 | 0.002 | 1.95 | 0.015 |
| 7747 | LCMT1 | -0.65 | 0.002 | -0.65 | $1.0×10^{-5}$ |

| Rank | Gene identifier | Versus all log2FC | Versus all q value | Versus healthy log2FC | Versus healthy q value |
|---|---|---|---|---|---|
| 7748 | FER1L6 | -0.74 | 0.002 | -0.31 | 0.158 |
| 7749 | CIDEA | 1.72 | 0.002 | 1.39 | 0.07 |
| 7750 | CHCHD3 | -0.52 | 0.002 | -0.51 | $2.6×10^{-5}$ |
| 7751 | RIPK1 | -0.89 | 0.002 | -0.53 | $1.3×10^{-5}$ |
| 7752 | FGFRL1 | 0.54 | 0.002 | 0.47 | $4.8×10^{-4}$ |
| 7753 | PLAGL1 | -0.91 | 0.002 | -0.37 | 0.004 |
| 7754 | PRPF19-DT | 1.64 | 0.002 | 2.74 | $8.9×10^{-4}$ |
| 7755 | CNTF | 0.70 | 0.002 | 0.55 | 0.082 |
| 7756 | ENSG00000271755.1 | -1.80 | 0.002 | -1.57 | 0.048 |
| 7757 | KLF7-IT1 | 1.78 | 0.002 | 1.60 | 0.07 |
| 7758 | COMMD6 | 0.31 | 0.002 | 0.32 | 0.007 |
| 7759 | C1ORF127 | 1.61 | 0.002 | 2.17 | 0.001 |
| 7760 | ADH4 | 1.82 | 0.002 | 1.12 | 0.181 |
| 7761 | PHYH | 0.54 | 0.002 | 0.05 | 0.592 |
| 7762 | SLC26A2 | 0.88 | 0.002 | 0.22 | 0.08 |
| 7763 | TEX38 | 1.76 | 0.002 | 2.69 | $2.7×10^{-4}$ |
| 7764 | ENSG00000232633.4 | -1.56 | 0.002 | -1.49 | 0.073 |
| 7765 | SFI1 | -0.81 | 0.002 | -0.61 | $5.1×10^{-4}$ |
| 7766 | ENSG00000187186.15 | 0.71 | 0.002 | 0.20 | 0.394 |
| 7767 | CDK2AP2 | 0.40 | 0.002 | 0.19 | 0.052 |
| 7768 | CEBPD | -0.71 | 0.002 | -0.19 | 0.3 |
| 7769 | U2AF1L5 | -0.58 | 0.002 | -0.38 | 0.001 |
| 7770 | CAMLG | 0.30 | 0.002 | 0.07 | 0.445 |
| 7771 | LPP | -0.77 | 0.002 | -1.16 | $2.9×10^{-5}$ |
| 7772 | U2AF1L4 | 0.41 | 0.002 | 0.88 | $9.5×10^{-5}$ |
| 7773 | RXRB | 0.39 | 0.002 | 0.27 | 0.001 |
| 7774 | DECR2 | 0.67 | 0.002 | 0.12 | 0.168 |
| 7775 | ENSG00000272077.1 | 1.04 | 0.002 | 1.39 | 0.005 |
| 7776 | ENSG00000277715.1 | 0.96 | 0.002 | 1.80 | 0.011 |
| 7777 | COPS5 | -0.24 | 0.002 | -0.27 | 0.002 |
| 7778 | SENP8 | 0.46 | 0.002 | 0.32 | 0.012 |
| 7779 | ENOX1 | -1.46 | 0.002 | -2.20 | $6.3×10^{-7}$ |
| 7780 | SLC1A3 | -1.18 | 0.002 | -0.18 | 0.48 |
| 7781 | PEAR1 | 1.64 | 0.002 | 1.85 | 0.019 |
| 7782 | MOSPD3 | 0.67 | 0.002 | 0.30 | 0.009 |
| 7783 | TUBG1 | 0.46 | 0.002 | 0.12 | 0.369 |
| 7784 | ENSG00000271021.1 | -1.60 | 0.002 | -0.62 | 0.528 |
| 7785 | EVA1C | -0.53 | 0.002 | -0.70 | $4.3×10^{-4}$ |
| 7786 | ACTR2 | -0.36 | 0.002 | -0.57 | $6.4×10^{-6}$ |
| 7787 | UACA | -0.78 | 0.002 | -1.42 | $3.2×10^{-6}$ |
| 7788 | EZH1 | -0.46 | 0.002 | -0.54 | $8.6×10^{-5}$ |
| 7789 | ENSG00000253200.1 | -0.49 | 0.002 | -0.27 | 0.101 |
| 7790 | ENSG00000226609.2 | 1.75 | 0.002 | 2.54 | 0.004 |
| 7791 | PARD6A | 1.11 | 0.002 | 0.26 | 0.415 |
| 7792 | ENSG00000227076.1 | 1.52 | 0.002 | 2.24 | 0.005 |
| 7793 | PEX2 | -0.39 | 0.002 | -0.66 | $2.1×10^{-4}$ |
| 7794 | CA3-AS1 | 1.54 | 0.002 | 2.18 | $6.0×10^{-4}$ |
| 7795 | UPK1A | 1.33 | 0.002 | 2.02 | 0.004 |
| 7796 | FRMPD3 | 1.52 | 0.002 | 2.72 | $4.8×10^{-4}$ |
| 7797 | IER3IP1 | -0.29 | 0.002 | -0.27 | 0.003 |

| Rank | Gene identifier | Versus all log2FC | Versus all q value | Versus healthy log2FC | Versus healthy q value |
|---|---|---|---|---|---|
| 7798 | RIC8B | -0.34 | 0.002 | -0.11 | 0.351 |
| 7799 | TMED4 | 0.22 | 0.002 | 0.23 | 0.001 |
| 7800 | ENSG00000259959.1 | -0.84 | 0.002 | -1.03 | 0.01 |
| 7801 | ZKSCAN3 | 0.62 | 0.002 | 0.54 | $7.8×10^{-5}$ |
| 7802 | ENSG00000286307.1 | -1.44 | 0.002 | -1.46 | 0.045 |
| 7803 | DENND3 | -1.03 | 0.002 | -0.87 | $1.1×10^{-4}$ |
| 7804 | MYADM | -0.39 | 0.002 | -0.52 | $1.7×10^{-6}$ |
| 7805 | TRAPPC2L | 0.51 | 0.002 | 0.14 | 0.242 |
| 7806 | ZSWIM4 | -1.26 | 0.002 | -0.60 | $4.7×10^{-4}$ |
| 7807 | VXN | 1.61 | 0.002 | 2.65 | $2.1×10^{-6}$ |
| 7808 | LINC02139 | 1.72 | 0.002 | 3.23 | $4.4×10^{-5}$ |
| 7809 | UBR4 | -0.62 | 0.002 | -0.24 | 0.016 |
| 7810 | ENSG00000230104.1 | 1.70 | 0.002 | 1.79 | 0.034 |
| 7811 | CAMKK2 | -0.84 | 0.003 | -0.85 | $4.9×10^{-6}$ |
| 7812 | VEGFD | 1.82 | 0.003 | 0.81 | 0.099 |
| 7813 | C3ORF36 | 1.84 | 0.003 | 2.29 | 0.009 |
| 7814 | CDC25C | -0.77 | 0.003 | -0.87 | $6.5×10^{-4}$ |
| 7815 | DYNLT2 | 0.72 | 0.003 | 1.19 | 0.001 |
| 7816 | FGD4 | -0.80 | 0.003 | -1.24 | $2.6×10^{-4}$ |
| 7817 | ENSG00000226824.8 | 0.56 | 0.003 | 0.95 | $9.3×10^{-4}$ |
| 7818 | PLEK2 | 0.66 | 0.003 | 0.85 | $2.5×10^{-4}$ |
| 7819 | ARHGAP45 | -2.43 | 0.003 | -1.24 | 0.005 |
| 7820 | TRUB2 | -0.27 | 0.003 | -0.37 | $2.0×10^{-4}$ |
| 7821 | LINC02422 | 1.36 | 0.003 | 0.72 | 0.085 |
| 7822 | SDHA | -0.67 | 0.003 | -0.78 | $4.4×10^{-6}$ |
| 7823 | SELENOP | 0.86 | 0.003 | 0.32 | 0.218 |
| 7824 | ZFP57 | 0.88 | 0.003 | 0.84 | 0.052 |
| 7825 | FAM174C | 0.33 | 0.003 | 0.48 | 0.01 |
| 7826 | TAF13 | 0.67 | 0.003 | 1.04 | $2.6×10^{-6}$ |
| 7827 | ARID1A | -0.34 | 0.003 | -0.33 | 0.004 |
| 7828 | MBP | -0.60 | 0.003 | -1.06 | $6.3×10^{-6}$ |
| 7829 | ENSG00000224905.8 | -1.31 | 0.003 | -1.44 | $5.4×10^{-4}$ |
| 7830 | KIAA0895L | 0.49 | 0.003 | 0.35 | 0.004 |
| 7831 | ENSG00000273254.1 | 1.43 | 0.003 | 2.01 | 0.003 |
| 7832 | PNMA8A | 1.25 | 0.003 | 0.96 | $3.8×10^{-5}$ |
| 7833 | ENSG00000274015.3 | 0.87 | 0.003 | 1.40 | 0.001 |
| 7834 | CSRNP3 | 1.18 | 0.003 | 0.30 | 0.441 |
| 7835 | TPGS1 | -0.39 | 0.003 | -0.51 | $2.4×10^{-4}$ |
| 7836 | HDHD5 | 0.54 | 0.003 | 0.48 | $2.7×10^{-4}$ |
| 7837 | ANKRD40 | 0.23 | 0.003 | 0.17 | 0.02 |
| 7838 | TXNDC5 | 0.35 | 0.003 | 0.09 | 0.16 |
| 7839 | ENSG00000249171.1 | 1.60 | 0.003 | 0.81 | 0.281 |
| 7840 | RNF31 | -0.65 | 0.003 | -0.19 | 0.04 |
| 7841 | PRR3 | -0.51 | 0.003 | -0.36 | 0.027 |
| 7842 | PYGB | 0.40 | 0.003 | 0.03 | 0.737 |
| 7843 | PCBP2P1 | 1.71 | 0.003 | 2.89 | $2.5×10^{-4}$ |
| 7844 | RBM18 | 0.42 | 0.003 | 0.71 | $1.3×10^{-5}$ |
| 7845 | MIR99AHG | -0.63 | 0.003 | -0.43 | 0.041 |
| 7846 | LINC00880 | 1.69 | 0.003 | 2.30 | 0.009 |
| 7847 | PAFAH2 | -0.48 | 0.003 | -0.81 | $1.2×10^{-5}$ |

| Rank | Gene identifier | Versus all log2FC | Versus all q value | Versus healthy log2FC | Versus healthy q value |
| --- | --- | --- | --- | --- | --- |
| 7848 | HAR1B | 1.73 | 0.003 | 3.08 | $7.7×10^{-5}$ |
| 7849 | PAN2 | 0.34 | 0.003 | 0.34 | 0.002 |
| 7850 | ENSG00000278995.1 | 1.84 | 0.003 | 2.12 | 0.031 |
| 7851 | RDH5 | 0.89 | 0.003 | 0.35 | 0.016 |
| 7852 | SNORD3B-2 | 2.22 | 0.003 | 3.82 | $1.0×10^{-4}$ |
| 7853 | NFRKB | 0.29 | 0.003 | 0.35 | $2.6×10^{-4}$ |
| 7854 | ODAD1 | 1.09 | 0.003 | 0.51 | 0.252 |
| 7855 | FAM189A2 | 1.64 | 0.003 | 1.67 | 0.048 |
| 7856 | INSYN1 | 0.66 | 0.003 | 0.62 | 0.001 |
| 7857 | ENSG00000288056.1 | 1.48 | 0.003 | 1.84 | 0.01 |
| 7858 | GOSR1 | -0.54 | 0.003 | -0.23 | 0.025 |
| 7859 | F2R | 0.81 | 0.003 | 0.41 | 0.019 |
| 7860 | KCNK5 | 2.02 | 0.003 | 3.23 | $5.6×10^{-6}$ |
| 7861 | SNORD104 | 1.35 | 0.003 | 2.62 | $6.5×10^{-5}$ |
| 7862 | C20ORF27 | 0.76 | 0.003 | 0.14 | 0.195 |
| 7863 | SMS | -0.42 | 0.003 | -0.60 | $8.0×10^{-6}$ |
| 7864 | F5 | 1.66 | 0.003 | 1.18 | 0.162 |
| 7865 | RRN3P3 | -1.11 | 0.003 | -0.42 | 0.07 |
| 7866 | ZNF772 | -0.38 | 0.003 | -0.46 | 0.018 |
| 7867 | RNVU1-1 | -1.66 | 0.003 | -1.17 | 0.172 |
| 7868 | ENSG00000281538.1 | 1.61 | 0.003 | 0.54 | 0.388 |
| 7869 | ZP3 | 0.66 | 0.003 | 0.30 | 0.213 |
| 7870 | CDR2L | 0.44 | 0.003 | 0.17 | 0.117 |
| 7871 | ZNF821 | 0.69 | 0.003 | 0.34 | 0.021 |
| 7872 | PTGIS | -1.16 | 0.003 | -1.43 | $9.7×10^{-5}$ |
| 7873 | PI4K2B | -1.08 | 0.003 | -0.74 | $5.5×10^{-6}$ |
| 7874 | PIP5K1A | -0.52 | 0.003 | -0.18 | 0.047 |
| 7875 | BCS1L | 0.60 | 0.003 | 0.12 | 0.305 |
| 7876 | C3ORF18 | 0.64 | 0.003 | 0.11 | 0.24 |
| 7877 | SPTSSA | 0.28 | 0.003 | 0.48 | $1.0×10^{-4}$ |
| 7878 | ENSG00000288873.1 | 0.76 | 0.003 | 1.21 | $7.7×10^{-4}$ |
| 7879 | PPP1R2P1 | 1.59 | 0.003 | 1.87 | 0.013 |
| 7880 | GRK1 | 1.55 | 0.003 | 1.91 | 0.005 |
| 7881 | CBX8 | 0.53 | 0.003 | 0.73 | $3.4×10^{-4}$ |
| 7882 | KCMF1 | -0.28 | 0.003 | -0.36 | $3.2×10^{-4}$ |
| 7883 | OSCP1 | 0.35 | 0.003 | 0.37 | 0.004 |
| 7884 | MAD2L1-DT | 1.20 | 0.003 | 1.82 | 0.006 |
| 7885 | ENSG00000262160.1 | 1.49 | 0.003 | 1.88 | 0.028 |
| 7886 | PXN | -0.35 | 0.003 | -0.58 | $4.6×10^{-6}$ |
| 7887 | PNP | 0.84 | 0.003 | 1.38 | $4.1×10^{-6}$ |
| 7888 | ENSG00000273226.1 | -1.27 | 0.003 | -1.68 | 0.004 |
| 7889 | VWA2 | 1.71 | 0.003 | 3.25 | $6.9×10^{-4}$ |
| 7890 | GAPLINC | 0.92 | 0.003 | 0.03 | 0.924 |
| 7891 | ELP2 | -0.43 | 0.003 | -0.53 | $1.5×10^{-4}$ |
| 7892 | CHMP6 | -0.37 | 0.003 | -0.58 | $3.9×10^{-5}$ |
| 7893 | SMIM19 | 0.48 | 0.003 | 0.16 | 0.233 |
| 7894 | DQX1 | 1.80 | 0.003 | 0.68 | 0.41 |
| 7895 | PLK4 | -0.82 | 0.003 | -1.41 | $3.6×10^{-6}$ |
| 7896 | ENSG00000244953.1 | 1.81 | 0.003 | 2.47 | 0.003 |
| 7897 | S100PBP | -0.42 | 0.003 | -0.44 | 0.002 |

| Rank | Gene identifier | Versus all log2FC | Versus all q value | Versus healthy log2FC | Versus healthy q value |
|---|---|---|---|---|---|
| 7898 | ZNF560 | -0.86 | 0.003 | -0.63 | 0.079 |
| 7899 | UBE2E1 | -0.54 | 0.003 | -0.12 | 0.123 |
| 7900 | ZNF566 | -0.45 | 0.003 | -0.49 | 0.006 |
| 7901 | SPATA17 | -1.00 | 0.003 | -1.54 | $2.5×10^{-4}$ |
| 7902 | ZNF295-AS1 | 1.49 | 0.003 | 2.33 | $2.5×10^{-5}$ |
| 7903 | CCDC90B | -0.25 | 0.003 | -0.38 | $7.1×10^{-4}$ |
| 7904 | ENSG00000235070.3 | 1.87 | 0.003 | 2.05 | 0.009 |
| 7905 | CDV3 | -0.51 | 0.003 | -0.29 | 0.002 |
| 7906 | MBD1 | 0.16 | 0.003 | 0.15 | 0.03 |
| 7907 | SENP2 | -0.24 | 0.003 | -0.28 | 0.013 |
| 7908 | ZBTB42 | -1.67 | 0.003 | -1.39 | $3.3×10^{-5}$ |
| 7909 | LSR | 0.57 | 0.003 | 0.41 | 0.046 |
| 7910 | GCAT | 0.87 | 0.003 | 0.18 | 0.32 |
| 7911 | DNAAF11 | -0.62 | 0.003 | -0.86 | $2.1×10^{-4}$ |
| 7912 | LINC01348 | 1.68 | 0.003 | 4.03 | $1.4×10^{-5}$ |
| 7913 | BAAT | 1.81 | 0.003 | 3.08 | 0.007 |
| 7914 | MAP2K3 | -0.71 | 0.003 | -0.60 | $1.9×10^{-5}$ |
| 7915 | GK | -0.97 | 0.003 | -0.45 | 0.022 |
| 7916 | STBD1 | 0.70 | 0.003 | 0.81 | $4.7×10^{-6}$ |
| 7917 | CAGE1 | 1.69 | 0.003 | 1.67 | 0.048 |
| 7918 | CIBAR1-DT | 1.61 | 0.003 | 2.07 | 0.013 |
| 7919 | SHC1 | 0.37 | 0.003 | 0.42 | $3.8×10^{-5}$ |
| 7920 | PPP1R35 | 0.31 | 0.003 | 0.24 | 0.038 |
| 7921 | ENSG00000259188.6 | 1.49 | 0.003 | 2.29 | 0.01 |
| 7922 | PBX4 | -0.66 | 0.003 | -0.55 | 0.037 |
| 7923 | PCDHGC5 | 0.86 | 0.003 | 0.55 | 0.001 |
| 7924 | C11ORF94 | 1.53 | 0.003 | 2.75 | $3.7×10^{-4}$ |
| 7925 | GPC6 | -0.44 | 0.003 | -0.60 | $7.7×10^{-5}$ |
| 7926 | ENSG00000267198.1 | -0.98 | 0.003 | -0.47 | 0.362 |
| 7927 | CTDNEP1 | 0.27 | 0.003 | 0.12 | 0.15 |
| 7928 | AKIP1 | 0.53 | 0.003 | 0.54 | $1.1×10^{-5}$ |
| 7929 | ENSG00000264187.1 | 2.03 | 0.003 | 1.72 | 0.059 |
| 7930 | NOTCH2NLB | -1.54 | 0.003 | -0.96 | 0.007 |
| 7931 | KLHDC3 | -0.66 | 0.003 | -0.76 | $3.1×10^{-6}$ |
| 7932 | SSR4 | 0.30 | 0.003 | 0.39 | 0.001 |
| 7933 | PHTF2 | 0.63 | 0.003 | 0.08 | 0.34 |
| 7934 | MROH1 | -0.44 | 0.003 | -0.54 | $7.4×10^{-6}$ |
| 7935 | ACVR2B | -0.76 | 0.003 | -0.56 | 0.03 |
| 7936 | GPRC5A | 1.16 | 0.003 | 2.10 | $7.6×10^{-8}$ |
| 7937 | HTATSF1 | 0.45 | 0.003 | 0.27 | 0.007 |
| 7938 | RPL22P1 | 0.38 | 0.003 | 0.38 | 0.069 |
| 7939 | ZNF561 | 0.36 | 0.003 | 0.11 | 0.352 |
| 7940 | AFG1L | -0.51 | 0.003 | -0.90 | $3.6×10^{-5}$ |
| 7941 | L3HYPDH | -0.62 | 0.003 | -0.16 | 0.331 |
| 7942 | NECAB2 | 0.89 | 0.003 | 1.18 | 0.01 |
| 7943 | ENSG00000289609.1 | 1.85 | 0.003 | 2.20 | $7.5×10^{-4}$ |
| 7944 | ENSG00000227540.1 | 0.89 | 0.003 | 0.86 | 0.007 |
| 7945 | KLHL3 | -0.91 | 0.003 | -0.74 | 0.025 |
| 7946 | ENSG00000279894.1 | 1.80 | 0.003 | 2.20 | 0.012 |
| 7947 | SNORA73B | 1.49 | 0.003 | 2.30 | $9.3×10^{-4}$ |

| Rank | Gene identifier | Versus all log2FC | Versus all q value | Versus healthy log2FC | Versus healthy q value |
| --- | --- | --- | --- | --- | --- |
| 7948 | C11ORF91 | 1.74 | 0.003 | 2.07 | 0.011 |
| 7949 | AWAT2 | 1.45 | 0.003 | 1.52 | 0.071 |
| 7950 | DRAM2 | -0.56 | 0.003 | -0.86 | $1.1×10^{-5}$ |
| 7951 | DHDDS | -0.35 | 0.003 | -0.60 | $3.4×10^{-6}$ |
| 7952 | ENSG00000289357.1 | -1.24 | 0.003 | -1.68 | 0.002 |
| 7953 | SRD5A1 | -0.38 | 0.003 | -0.45 | 0.006 |
| 7954 | MAPKBP1 | 0.29 | 0.003 | 0.19 | 0.01 |
| 7955 | ENSG00000220370.1 | 1.02 | 0.003 | 1.01 | 0.043 |
| 7956 | VHLL | 1.30 | 0.003 | 1.48 | 0.125 |
| 7957 | EPM2AIP1 | 0.50 | 0.003 | 0.16 | 0.138 |
| 7958 | CXCL6 | 0.86 | 0.003 | 1.41 | $7.4×10^{-4}$ |
| 7959 | ZIC1 | 0.41 | 0.003 | 0.35 | 0.027 |
| 7960 | KCNJ5 | 1.14 | 0.003 | 0.81 | 0.087 |
| 7961 | KDM4A-AS1 | 0.85 | 0.003 | 1.02 | 0.022 |
| 7962 | STAT3 | -0.58 | 0.003 | -0.05 | 0.702 |
| 7963 | ENSG00000289626.1 | 1.18 | 0.003 | 2.44 | $5.4×10^{-5}$ |
| 7964 | ENSG00000287207.1 | 1.66 | 0.003 | 2.93 | $7.5×10^{-5}$ |
| 7965 | LRRC34 | -0.81 | 0.003 | -1.09 | $4.8×10^{-5}$ |
| 7966 | ENSG00000260475.1 | 1.78 | 0.003 | 2.57 | 0.009 |
| 7967 | H1-10 | -0.60 | 0.003 | -0.40 | $1.6×10^{-4}$ |
| 7968 | ENSG00000287599.1 | 1.22 | 0.003 | 1.55 | 0.036 |
| 7969 | RDH13 | 0.44 | 0.003 | 0.30 | 0.051 |
| 7970 | MARCHF3 | 0.66 | 0.003 | 0.98 | $9.5×10^{-5}$ |
| 7971 | ENSG00000223773.8 | -0.83 | 0.003 | -0.29 | 0.053 |
| 7972 | NCOA4 | -0.28 | 0.003 | -0.18 | 0.08 |
| 7973 | ENSG00000234147.3 | 1.71 | 0.003 | 1.39 | 0.002 |
| 7974 | GLIPR2 | 0.39 | 0.003 | 0.24 | 0.016 |
| 7975 | LINC02874 | 1.35 | 0.003 | 1.28 | 0.159 |
| 7976 | ENSG00000276436.1 | 1.67 | 0.003 | 1.86 | 0.024 |
| 7977 | SERPINA6 | 1.89 | 0.003 | 2.66 | 0.004 |
| 7978 | IMMT | -0.30 | 0.003 | -0.46 | $2.0×10^{-5}$ |
| 7979 | SEC14L5 | -1.62 | 0.003 | -2.32 | $1.1×10^{-4}$ |
| 7980 | ZIC2 | 1.75 | 0.003 | 2.30 | 0.007 |
| 7981 | CELF2 | -0.81 | 0.003 | -1.14 | $4.1×10^{-5}$ |
| 7982 | ALS2CL | 0.60 | 0.003 | 0.53 | 0.004 |
| 7983 | MED20 | -0.37 | 0.003 | -0.58 | $2.4×10^{-4}$ |
| 7984 | GTF2H2C | -0.36 | 0.003 | -0.36 | 0.023 |
| 7985 | LPAR6 | 0.98 | 0.003 | 1.77 | $8.3×10^{-6}$ |
| 7986 | FBRSL1 | -0.33 | 0.003 | -0.33 | $4.4×10^{-4}$ |
| 7987 | NT5DC2 | 1.49 | 0.003 | 0.11 | 0.327 |
| 7988 | LINP1 | 1.74 | 0.003 | 1.95 | 0.029 |
| 7989 | OSER1-DT | 0.82 | 0.003 | 0.38 | 0.015 |
| 7990 | TBC1D8 | -0.95 | 0.003 | -1.57 | $1.5×10^{-6}$ |
| 7991 | ZNF763 | -1.04 | 0.003 | -0.81 | 0.112 |
| 7992 | SMIM11B | 1.77 | 0.003 | 1.04 | 0.115 |
| 7993 | LRIG1 | -0.60 | 0.003 | -0.54 | $3.7×10^{-5}$ |
| 7994 | NFATC1 | -0.49 | 0.003 | -0.46 | $5.5×10^{-5}$ |
| 7995 | LRRC32 | 0.47 | 0.003 | 0.59 | 0.001 |
| 7996 | HMGN5 | 0.58 | 0.003 | 0.55 | 0.002 |
| 7997 | UPF1 | 0.22 | 0.003 | 0.25 | 0.005 |

| Rank | Gene identifier | Versus all log2FC | Versus all q value | Versus healthy log2FC | Versus healthy q value |
| --- | --- | --- | --- | --- | --- |
| 7998 | ENSG00000286388.1 | 0.43 | 0.003 | 0.17 | 0.255 |
| 7999 | SOX2 | 1.52 | 0.003 | 1.79 | 0.017 |
| 8000 | OR10AC1 | 1.84 | 0.003 | 2.60 | 0.006 |
| 8001 | RPS27A | 0.34 | 0.003 | 0.29 | 0.011 |
| 8002 | ATP6AP1L | -0.80 | 0.003 | -1.19 | $5.5×10^{-5}$ |
| 8003 | DLG2 | 0.84 | 0.003 | 0.68 | 0.007 |
| 8004 | OTUB1 | 0.31 | 0.003 | 0.35 | $3.6×10^{-4}$ |
| 8005 | TBCB | 0.30 | 0.003 | 0.14 | 0.195 |
| 8006 | GPAM | 0.84 | 0.003 | 0.18 | 0.069 |
| 8007 | ERCC6L | -1.04 | 0.003 | -1.72 | $1.4×10^{-5}$ |
| 8008 | EPB41L4B | 1.37 | 0.003 | 1.74 | 0.034 |
| 8009 | ENSG00000234062.9 | -1.22 | 0.003 | -0.61 | 0.12 |
| 8010 | ENSG00000228216.1 | 1.69 | 0.003 | 2.39 | $8.0×10^{-4}$ |
| 8011 | C1QTNF2 | 0.69 | 0.003 | 0.11 | 0.466 |
| 8012 | DNAH14 | 0.50 | 0.003 | 0.07 | 0.753 |
| 8013 | ZNF641 | 0.79 | 0.003 | 1.16 | $3.8×10^{-8}$ |
| 8014 | TRAM1 | -0.43 | 0.003 | -0.38 | $3.0×10^{-5}$ |
| 8015 | SLC6A6 | -0.58 | 0.003 | -0.35 | 0.007 |
| 8016 | KDM1B | -0.35 | 0.003 | -0.61 | $2.9×10^{-5}$ |
| 8017 | ENSG00000280087.1 | 1.73 | 0.003 | 2.36 | 0.005 |
| 8018 | PDGFC | -0.73 | 0.003 | -1.08 | $1.6×10^{-8}$ |
| 8019 | RDH8 | 1.97 | 0.003 | 2.61 | 0.005 |
| 8020 | NR4A1 | 1.16 | 0.003 | 2.35 | $7.9×10^{-8}$ |
| 8021 | ENSG00000279667.1 | 1.75 | 0.003 | 2.45 | 0.036 |
| 8022 | TBRG1 | 0.34 | 0.003 | 0.61 | $3.5×10^{-6}$ |
| 8023 | MIR6753 | -1.78 | 0.003 | -0.07 | 0.953 |
| 8024 | HAS2 | -1.01 | 0.003 | -0.61 | $2.9×10^{-5}$ |
| 8025 | ZNF296 | 1.05 | 0.003 | 1.83 | $3.8×10^{-4}$ |
| 8026 | SUCLA2-AS1 | 1.73 | 0.003 | 1.07 | 0.171 |
| 8027 | ENSG00000215158.9 | -0.84 | 0.003 | -0.83 | 0.005 |
| 8028 | FAM83C | 1.99 | 0.003 | 2.64 | 0.01 |
| 8029 | ENSG00000272657.1 | -1.49 | 0.003 | -2.16 | 0.003 |
| 8030 | ENSG00000287024.1 | 0.97 | 0.003 | 1.87 | 0.003 |
| 8031 | CDK4 | 0.59 | 0.003 | 0.37 | 0.002 |
| 8032 | PIP4K2A | -0.27 | 0.003 | -0.33 | 0.004 |
| 8033 | MTMR3 | -0.26 | 0.003 | -0.41 | $8.0×10^{-4}$ |
| 8034 | NFATC3 | -0.52 | 0.003 | -0.29 | 0.017 |
| 8035 | C22ORF46 | 0.38 | 0.003 | 0.27 | 0.013 |
| 8036 | RPL29 | 0.23 | 0.003 | 0.16 | 0.065 |
| 8037 | RNF138 | -0.67 | 0.003 | -0.24 | 0.116 |
| 8038 | LINC00922 | 1.03 | 0.003 | 1.71 | 0.008 |
| 8039 | ABHD17B | -0.48 | 0.003 | -0.45 | 0.001 |
| 8040 | SLX1A-SULT1A3 | 0.58 | 0.003 | 1.03 | 0.002 |
| 8041 | ZC3H6 | -0.60 | 0.003 | -0.60 | $7.2×10^{-5}$ |
| 8042 | SULT1C2 | 1.08 | 0.003 | 1.73 | 0.007 |
| 8043 | PPP3CB-AS1 | -0.48 | 0.003 | -0.26 | 0.135 |
| 8044 | AP1M1 | -0.58 | 0.003 | -0.57 | $6.6×10^{-6}$ |
| 8045 | PPARG | -0.50 | 0.003 | -0.84 | $1.8×10^{-5}$ |
| 8046 | LINC01016 | 1.73 | 0.003 | 2.69 | $3.7×10^{-4}$ |
| 8047 | ENSG00000288717.1 | 1.56 | 0.003 | 2.09 | 0.008 |

| Rank | Gene identifier | Versus all log2FC | Versus all q value | Versus healthy log2FC | Versus healthy q value |
|---|---|---|---|---|---|
| 8048 | NEK6 | -0.60 | 0.003 | -0.84 | $7.4×10^{-5}$ |
| 8049 | C1QTNF12 | 0.87 | 0.003 | 1.00 | 0.007 |
| 8050 | ENSG00000289565.1 | 2.50 | 0.003 | 2.85 | 0.048 |
| 8051 | ENSG00000285839.1 | 2.31 | 0.003 | 2.33 | 0.086 |
| 8052 | LINC01485 | 1.64 | 0.003 | 2.75 | $2.4×10^{-4}$ |
| 8053 | ENSG00000277954.1 | -2.16 | 0.003 | -1.24 | 0.327 |
| 8054 | TGFB2 | 1.39 | 0.003 | 1.64 | $4.6×10^{-4}$ |
| 8055 | DLC1 | -0.58 | 0.003 | -0.42 | $1.3×10^{-4}$ |
| 8056 | ENSG00000288612.1 | 0.76 | 0.003 | 0.91 | 0.037 |
| 8057 | C16ORF46 | 1.26 | 0.003 | 1.37 | $2.1×10^{-4}$ |
| 8058 | MLH3 | -0.51 | 0.003 | -0.20 | 0.222 |
| 8059 | FAAH2 | -1.56 | 0.003 | -1.50 | 0.058 |
| 8060 | LMBRD2 | 0.43 | 0.003 | 0.07 | 0.529 |
| 8061 | NTNG2 | -1.19 | 0.003 | -0.57 | 0.036 |
| 8062 | ENSG00000272824.1 | -1.59 | 0.003 | -0.62 | 0.428 |
| 8063 | DHX37 | -0.64 | 0.003 | -0.22 | 0.063 |
| 8064 | EAF1 | 1.03 | 0.003 | 1.72 | $1.2×10^{-7}$ |
| 8065 | ENSG00000272944.1 | 1.12 | 0.003 | 1.56 | 0.018 |
| 8066 | VILL | -0.60 | 0.003 | -0.41 | 0.018 |
| 8067 | CTDSPL2 | -0.54 | 0.003 | -0.37 | 0.013 |
| 8068 | TMED1 | 0.45 | 0.003 | 0.46 | $8.4×10^{-4}$ |
| 8069 | SEMA4F | 0.59 | 0.003 | 0.27 | 0.022 |
| 8070 | CLDN15 | 0.56 | 0.003 | 0.87 | $6.0×10^{-4}$ |
| 8071 | IDE | -0.37 | 0.003 | -0.57 | $2.0×10^{-4}$ |
| 8072 | ENSG00000287815.2 | 1.13 | 0.003 | 0.17 | 0.644 |
| 8073 | POGK | -0.37 | 0.003 | -0.42 | $4.4×10^{-4}$ |
| 8074 | OTULIN | -0.30 | 0.003 | -0.21 | 0.109 |
| 8075 | ENSG00000226149.6 | -1.65 | 0.003 | -0.64 | 0.42 |
| 8076 | ZNF195 | 0.34 | 0.003 | 0.57 | $2.0×10^{-4}$ |
| 8077 | AACS | -0.50 | 0.003 | -0.70 | $2.0×10^{-5}$ |
| 8078 | BTBD1 | -0.18 | 0.003 | -0.27 | $1.6×10^{-4}$ |
| 8079 | ENSG00000225850.4 | 1.59 | 0.003 | 2.17 | 0.007 |
| 8080 | MARS1 | -0.86 | 0.003 | -0.51 | $5.0×10^{-6}$ |
| 8081 | BBS7 | -0.33 | 0.003 | -0.42 | 0.002 |
| 8082 | ENSG00000256646.8 | 0.49 | 0.003 | 0.45 | 0.004 |
| 8083 | ANTXR2 | -0.63 | 0.003 | -0.42 | $7.7×10^{-4}$ |
| 8084 | PGGT1BP1 | 1.27 | 0.003 | 1.95 | 0.002 |
| 8085 | NAPB | 0.46 | 0.003 | 0.82 | $8.1×10^{-6}$ |
| 8086 | LINC00211 | 1.29 | 0.003 | 0.96 | 0.021 |
| 8087 | ENSG00000260772.1 | -1.22 | 0.003 | -1.36 | $8.3×10^{-5}$ |
| 8088 | COA6 | 0.48 | 0.003 | 0.64 | 0.001 |
| 8089 | SUZ12P1 | -0.61 | 0.003 | -0.30 | 0.126 |
| 8090 | SLC28A3 | 1.63 | 0.003 | 1.66 | 0.01 |
| 8091 | POLRMT | 0.39 | 0.003 | 0.40 | $3.8×10^{-4}$ |
| 8092 | ENSG00000257497.2 | 1.34 | 0.003 | 1.08 | 0.11 |
| 8093 | ENSG00000284610.1 | 1.71 | 0.003 | 2.16 | 0.022 |
| 8094 | ENSG00000285278.1 | 1.70 | 0.003 | 2.53 | $1.3×10^{-4}$ |
| 8095 | RAB8B | -0.77 | 0.003 | -0.27 | 0.006 |
| 8096 | LINC01907 | 1.77 | 0.003 | 2.59 | 0.009 |
| 8097 | IGLV5-52 | 2.67 | 0.003 | 2.44 | 0.231 |

| Rank | Gene identifier | Versus all log2FC | Versus all q value | Versus healthy log2FC | Versus healthy q value |
| --- | --- | --- | --- | --- | --- |
| 8098 | LPXN | -0.97 | 0.003 | -0.57 | $3.6×10^{-4}$ |
| 8099 | HCG20 | 1.87 | 0.003 | 3.08 | $2.4×10^{-4}$ |
| 8100 | CHTF8 | 0.24 | 0.003 | 0.39 | $2.3×10^{-4}$ |
| 8101 | ENSG00000277437.1 | -2.00 | 0.003 | -1.47 | 0.131 |
| 8102 | ANO8 | 0.59 | 0.003 | 0.12 | 0.206 |
| 8103 | FBL | 0.33 | 0.003 | 0.05 | 0.645 |
| 8104 | ADM | -0.87 | 0.003 | -0.54 | $2.9×10^{-6}$ |
| 8105 | ZSCAN12 | 0.36 | 0.003 | 0.63 | $2.9×10^{-5}$ |
| 8106 | SPP1 | 0.81 | 0.003 | 1.21 | 0.003 |
| 8107 | LAPTM5 | 0.81 | 0.003 | 0.80 | $2.0×10^{-4}$ |
| 8108 | ENSG00000240093.1 | 1.51 | 0.003 | 2.17 | 0.013 |
| 8109 | SEMA4D | -1.46 | 0.003 | -0.47 | 0.04 |
| 8110 | STAMBPL1 | -0.87 | 0.003 | -0.62 | $1.7×10^{-4}$ |
| 8111 | IKZF2 | -1.78 | 0.003 | -0.92 | $3.9×10^{-4}$ |
| 8112 | ATAD2 | -0.51 | 0.003 | -0.90 | $1.0×10^{-4}$ |
| 8113 | FHIP1A | 1.03 | 0.003 | 0.40 | 0.143 |
| 8114 | ENSG00000269210.2 | 1.25 | 0.003 | 2.01 | 0.004 |
| 8115 | FBXO30 | -0.68 | 0.003 | -0.31 | 0.016 |
| 8116 | CINP | -0.25 | 0.003 | -0.31 | $5.0×10^{-4}$ |
| 8117 | CHD3 | 0.63 | 0.003 | 0.27 | $3.0×10^{-4}$ |
| 8118 | MTCO2P12 | 0.71 | 0.003 | 0.61 | 0.145 |
| 8119 | VSIG10L2 | 1.59 | 0.003 | 1.87 | 0.026 |
| 8120 | CDC42-AS1 | 1.41 | 0.003 | 2.46 | 0.001 |
| 8121 | ENSG00000255775.1 | 1.78 | 0.003 | 1.49 | 0.064 |
| 8122 | ENSG00000276110.1 | 1.62 | 0.003 | 2.00 | 0.029 |
| 8123 | KIRREL3-AS3 | 1.67 | 0.003 | 2.22 | 0.008 |
| 8124 | RUFY1-AS1 | 1.67 | 0.003 | 3.87 | $2.4×10^{-6}$ |
| 8125 | DGKQ | -0.44 | 0.003 | -0.34 | 0.002 |
| 8126 | ZNF283 | -0.46 | 0.003 | -0.29 | 0.044 |
| 8127 | OMA1 | -0.60 | 0.003 | -1.04 | $7.6×10^{-5}$ |
| 8128 | GHET1 | 1.28 | 0.003 | 0.87 | 0.091 |
| 8129 | ENSG00000289602.1 | 1.54 | 0.003 | 2.12 | 0.003 |
| 8130 | DNAH7 | -0.78 | 0.003 | -0.68 | 0.014 |
| 8131 | TXLNA | 0.32 | 0.003 | 0.22 | 0.003 |
| 8132 | SPTLC1 | -0.20 | 0.003 | -0.27 | 0.001 |
| 8133 | MIATNB | -0.47 | 0.003 | -0.51 | 0.013 |
| 8134 | ATXN10 | -0.34 | 0.003 | -0.58 | $6.8×10^{-7}$ |
| 8135 | ENSG00000231563.2 | 1.35 | 0.003 | 1.18 | 0.04 |
| 8136 | RDH11 | 0.31 | 0.003 | 0.35 | $6.4×10^{-4}$ |
| 8137 | PPIAP46 | 1.14 | 0.003 | 1.17 | 0.106 |
| 8138 | RP9P | -0.40 | 0.003 | -0.33 | 0.01 |
| 8139 | HSD17B6 | 1.01 | 0.003 | 0.77 | 0.054 |
| 8140 | MEOX2 | -1.70 | 0.003 | -2.52 | $8.8×10^{-7}$ |
| 8141 | ENSG00000236710.1 | 1.58 | 0.003 | 2.96 | $1.0×10^{-4}$ |
| 8142 | ENSG00000286667.1 | 1.04 | 0.003 | 0.63 | 0.023 |
| 8143 | ENSG00000254682.2 | 1.12 | 0.003 | 0.76 | 0.109 |
| 8144 | GALNT10 | -0.38 | 0.003 | -0.67 | $1.6×10^{-6}$ |
| 8145 | FAM228B | -0.38 | 0.003 | -0.54 | 0.002 |
| 8146 | DOCK1 | -0.70 | 0.003 | -1.25 | $1.2×10^{-5}$ |
| 8147 | GAS2L1 | 0.45 | 0.003 | 0.16 | 0.272 |

| Rank | Gene identifier | Versus all log2FC | Versus all q value | Versus healthy log2FC | Versus healthy q value |
| --- | --- | --- | --- | --- | --- |
| 8148 | ENSG00000238287.1 | 1.01 | 0.003 | 1.46 | 0.036 |
| 8149 | CFAP157 | 1.16 | 0.003 | 0.59 | 0.341 |
| 8150 | FSTL5 | -1.85 | 0.003 | -2.02 | 0.012 |
| 8151 | STX12 | -0.52 | 0.003 | -0.39 | 0.005 |
| 8152 | GET1 | 1.10 | 0.003 | 0.09 | 0.449 |
| 8153 | RBL2 | -0.66 | 0.003 | -0.95 | $1.6×10^{-4}$ |
| 8154 | ENSG00000280143.1 | 1.60 | 0.003 | 2.11 | 0.017 |
| 8155 | ENSG00000257390.5 | 1.61 | 0.003 | 2.32 | 0.013 |
| 8156 | ENSG00000258561.2 | 1.18 | 0.003 | 0.69 | 0.211 |
| 8157 | SRI | -0.35 | 0.003 | -0.60 | $6.6×10^{-6}$ |
| 8158 | ENSG00000272655.2 | -0.43 | 0.003 | -0.49 | 0.009 |
| 8159 | APH1B | 0.49 | 0.003 | 0.05 | 0.588 |
| 8160 | MRRF | -0.33 | 0.003 | -0.42 | $9.0×10^{-5}$ |
| 8161 | PTPN20 | 1.11 | 0.004 | 1.16 | 0.011 |
| 8162 | PGAP4 | 0.59 | 0.004 | 0.20 | 0.024 |
| 8163 | PTPRC | 1.99 | 0.004 | 3.39 | $8.2×10^{-5}$ |
| 8164 | MIR762HG | 0.95 | 0.004 | 1.06 | 0.001 |
| 8165 | ENSG00000236209.1 | 1.38 | 0.004 | 1.48 | 0.051 |
| 8166 | USP48 | -0.49 | 0.004 | -0.66 | $6.8×10^{-5}$ |
| 8167 | ENSG00000255836.1 | 0.84 | 0.004 | 1.52 | $8.6×10^{-5}$ |
| 8168 | MUTYH | 0.40 | 0.004 | 0.22 | 0.069 |
| 8169 | ENSG00000270361.1 | 1.57 | 0.004 | 0.85 | 0.378 |
| 8170 | BCL9L | -0.42 | 0.004 | -0.51 | $1.6×10^{-5}$ |
| 8171 | IRF2-DT | -0.81 | 0.004 | -0.23 | 0.446 |
| 8172 | NDST1 | -0.40 | 0.004 | -0.60 | $3.4×10^{-6}$ |
| 8173 | GOLPH3L | -0.32 | 0.004 | -0.37 | $9.2×10^{-4}$ |
| 8174 | ENSG00000228133.3 | 1.50 | 0.004 | 1.81 | 0.059 |
| 8175 | SPTY2D1 | 0.38 | 0.004 | 0.47 | $6.2×10^{-5}$ |
| 8176 | FOXA3 | 1.91 | 0.004 | 2.51 | 0.01 |
| 8177 | ENSG00000223478.2 | 0.94 | 0.004 | 0.37 | 0.068 |
| 8178 | ZDBF2 | 0.63 | 0.004 | 0.79 | $8.8×10^{-7}$ |
| 8179 | APC | -0.41 | 0.004 | -0.66 | $1.9×10^{-4}$ |
| 8180 | NIPSNAP3A | 0.67 | 0.004 | 0.49 | $1.8×10^{-4}$ |
| 8181 | HELB | -0.96 | 0.004 | -0.46 | 0.056 |
| 8182 | ENSG00000261553.5 | -1.36 | 0.004 | -0.41 | 0.139 |
| 8183 | GLYR1 | -0.22 | 0.004 | -0.24 | 0.002 |
| 8184 | B3GALT5 | 1.39 | 0.004 | 1.75 | 0.002 |
| 8185 | ARSB | 0.35 | 0.004 | 0.35 | $2.1×10^{-4}$ |
| 8186 | SHQ1 | -0.47 | 0.004 | -0.56 | $2.8×10^{-4}$ |
| 8187 | HAAO | 1.37 | 0.004 | 0.97 | 0.029 |
| 8188 | TMOD3 | -0.49 | 0.004 | -0.62 | $4.8×10^{-6}$ |
| 8189 | ENSG00000267940.1 | 1.44 | 0.004 | 1.24 | 0.117 |
| 8190 | ENSG00000273295.1 | 0.70 | 0.004 | 1.11 | 0.016 |
| 8191 | NHEJ1 | -0.54 | 0.004 | -0.82 | $1.3×10^{-5}$ |
| 8192 | FXN | 0.47 | 0.004 | 0.22 | 0.206 |
| 8193 | MBLAC1 | 0.49 | 0.004 | 0.26 | 0.249 |
| 8194 | XDH | 1.05 | 0.004 | 1.69 | $4.8×10^{-4}$ |
| 8195 | R3HCC1 | 0.47 | 0.004 | -0.01 | 0.958 |
| 8196 | YIPF4 | -0.37 | 0.004 | -0.35 | 0.002 |
| 8197 | ENSG00000254812.2 | 1.38 | 0.004 | 1.66 | 0.026 |

| Rank | Gene identifier | Versus all log2FC | Versus all q value | Versus healthy log2FC | Versus healthy q value |
|---|---|---|---|---|---|
| 8198 | ENSG00000286364.1 | 1.41 | 0.004 | 1.44 | 0.07 |
| 8199 | ENSG00000227438.1 | 1.12 | 0.004 | 0.00 | 0.997 |
| 8200 | ENSG00000261135.1 | 1.84 | 0.004 | 1.76 | 0.111 |
| 8201 | ENSG00000269001.3 | -0.77 | 0.004 | -0.44 | 0.017 |
| 8202 | MOB3A | -0.57 | 0.004 | -1.03 | $5.1×10^{-7}$ |
| 8203 | ZNF700 | -0.40 | 0.004 | -0.22 | 0.161 |
| 8204 | TBCA | -0.27 | 0.004 | -0.16 | 0.068 |
| 8205 | KRT18P31 | 1.62 | 0.004 | 2.30 | 0.002 |
| 8206 | CIRBP | 0.49 | 0.004 | 0.43 | $1.8×10^{-4}$ |
| 8207 | ENSG00000278986.1 | 1.20 | 0.004 | 2.65 | $2.6×10^{-4}$ |
| 8208 | ENSG00000261187.1 | 1.43 | 0.004 | 1.87 | 0.031 |
| 8209 | CPEB1 | 0.71 | 0.004 | 0.37 | 0.003 |
| 8210 | PDE12 | -0.20 | 0.004 | -0.14 | 0.171 |
| 8211 | MTURN | 0.81 | 0.004 | 0.28 | 0.041 |
| 8212 | PPP2R2A | -0.75 | 0.004 | -0.21 | 0.016 |
| 8213 | RALY | -0.22 | 0.004 | -0.31 | $2.2×10^{-4}$ |
| 8214 | TNFRSF1B | -0.84 | 0.004 | -0.32 | 0.002 |
| 8215 | ENSG00000271926.1 | 1.73 | 0.004 | 1.96 | 0.046 |
| 8216 | KIF27 | -0.48 | 0.004 | -0.38 | 0.025 |
| 8217 | PPP3CC | -0.83 | 0.004 | -0.44 | $1.8×10^{-4}$ |
| 8218 | ATP6V0D2 | 1.77 | 0.004 | 1.98 | $1.3×10^{-4}$ |
| 8219 | PLA2G5 | 1.61 | 0.004 | 1.88 | 0.035 |
| 8220 | PSMD8 | 0.37 | 0.004 | 0.44 | $1.2×10^{-4}$ |
| 8221 | PCYT1A | 0.40 | 0.004 | 0.00 | 0.984 |
| 8222 | SUN1 | -0.46 | 0.004 | -0.73 | $1.3×10^{-5}$ |
| 8223 | CYP2C8 | -1.70 | 0.004 | -0.88 | 0.396 |
| 8224 | PRDX2 | 0.30 | 0.004 | 0.28 | $7.3×10^{-4}$ |
| 8225 | PFN1P11 | 1.78 | 0.004 | 1.53 | 0.123 |
| 8226 | SLC13A3 | -0.90 | 0.004 | -0.28 | 0.199 |
| 8227 | RANBP2 | -0.49 | 0.004 | -0.39 | 0.011 |
| 8228 | RPL34P8 | 1.13 | 0.004 | 1.30 | 0.116 |
| 8229 | GVINP2 | -0.83 | 0.004 | -0.65 | 0.015 |
| 8230 | C8ORF48 | 0.86 | 0.004 | 0.49 | 0.034 |
| 8231 | ENSG00000234699.1 | 0.95 | 0.004 | 1.16 | 0.003 |
| 8232 | ENSG00000281974.1 | 1.58 | 0.004 | 1.39 | 0.052 |
| 8233 | WFDC21P | 0.82 | 0.004 | 1.19 | 0.002 |
| 8234 | ANKRD29 | 0.47 | 0.004 | 0.37 | 0.017 |
| 8235 | ENSG00000289301.1 | 1.56 | 0.004 | 1.54 | 0.07 |
| 8236 | PRXL2A | 0.83 | 0.004 | 0.53 | 0.09 |
| 8237 | ENSG00000243802.2 | 1.48 | 0.004 | 0.86 | 0.276 |
| 8238 | ENSG00000286216.1 | -1.63 | 0.004 | -1.24 | 0.149 |
| 8239 | CPA3 | 1.72 | 0.004 | 2.05 | 0.016 |
| 8240 | XPO7 | -0.42 | 0.004 | -0.73 | $2.6×10^{-5}$ |
| 8241 | BLZF1 | -1.32 | 0.004 | -0.41 | 0.004 |
| 8242 | YTHDF3 | -0.45 | 0.004 | -0.39 | 0.002 |
| 8243 | GTPBP3 | 0.55 | 0.004 | 0.19 | 0.097 |
| 8244 | SGCB | 0.44 | 0.004 | 0.61 | $6.1×10^{-7}$ |
| 8245 | CYTH1 | -0.80 | 0.004 | -0.31 | 0.003 |
| 8246 | FDFT1 | -0.64 | 0.004 | -1.21 | $1.3×10^{-7}$ |
| 8247 | ENSG00000276115.1 | -1.53 | 0.004 | -1.81 | 0.028 |

| Rank | Gene identifier | Versus all log2FC | Versus all q value | Versus healthy log2FC | Versus healthy q value |
| --- | --- | --- | --- | --- | --- |
| 8248 | MTHFD1L | -0.48 | 0.004 | -0.31 | 0.003 |
| 8249 | SH3BGRL3 | 0.37 | 0.004 | 0.25 | 0.007 |
| 8250 | ENSG00000286885.2 | 1.80 | 0.004 | 2.72 | 0.004 |
| 8251 | HUS1 | -0.48 | 0.004 | -0.25 | 0.03 |
| 8252 | MPDZ | -0.53 | 0.004 | -0.87 | 0.001 |
| 8253 | UBE4A | -0.24 | 0.004 | -0.38 | 0.001 |
| 8254 | ENSG00000283549.1 | -1.74 | 0.004 | -1.75 | 0.039 |
| 8255 | RADIL | -0.49 | 0.004 | -0.64 | $6.2×10^{-4}$ |
| 8256 | ENSG00000225399.4 | -0.83 | 0.004 | -1.43 | $5.7×10^{-5}$ |
| 8257 | DUSP10 | -1.14 | 0.004 | -0.82 | $1.0×10^{-5}$ |
| 8258 | CRYAB | 0.41 | 0.004 | 0.42 | 0.002 |
| 8259 | LINC01715 | 1.49 | 0.004 | 0.59 | 0.531 |
| 8260 | CRYBB2P1 | -0.64 | 0.004 | -0.12 | 0.501 |
| 8261 | LINC01460 | 1.53 | 0.004 | 1.96 | 0.007 |
| 8262 | UXT | 0.22 | 0.004 | 0.28 | 0.007 |
| 8263 | ENSG00000283098.2 | 1.47 | 0.004 | 1.62 | 0.035 |
| 8264 | ZSCAN16-AS1 | 0.50 | 0.004 | 0.32 | 0.086 |
| 8265 | SS18L2 | 0.36 | 0.004 | 0.54 | 0.004 |
| 8266 | KLRK1-AS1 | 1.42 | 0.004 | 2.70 | $1.8×10^{-4}$ |
| 8267 | ASS1 | -0.64 | 0.004 | -0.65 | $7.3×10^{-4}$ |
| 8268 | ENSG00000254002.3 | 1.17 | 0.004 | 1.33 | 0.006 |
| 8269 | PSMD13 | 0.19 | 0.004 | 0.09 | 0.461 |
| 8270 | KIF11 | -0.72 | 0.004 | -1.35 | $1.6×10^{-6}$ |
| 8271 | ENSG00000284626.1 | 1.90 | 0.004 | 1.27 | 0.082 |
| 8272 | ENSG00000235560.4 | 0.96 | 0.004 | 0.64 | 0.065 |
| 8273 | NCKAP5 | -1.09 | 0.004 | -1.01 | 0.01 |
| 8274 | PRDX4 | 0.38 | 0.004 | 0.37 | 0.001 |
| 8275 | RPN2 | 0.27 | 0.004 | 0.37 | $4.5×10^{-5}$ |
| 8276 | FLII | -0.25 | 0.004 | -0.37 | $7.5×10^{-6}$ |
| 8277 | UBE2Q2 | -0.43 | 0.004 | -0.60 | $4.8×10^{-5}$ |
| 8278 | PES1 | 0.47 | 0.004 | 0.59 | $1.0×10^{-3}$ |
| 8279 | SLC5A5 | 1.70 | 0.004 | 1.90 | 0.008 |
| 8280 | PKIA-AS1 | -1.68 | 0.004 | -0.69 | 0.328 |
| 8281 | RPS6KB2 | 0.46 | 0.004 | 0.06 | 0.614 |
| 8282 | GUCY1A2 | -1.50 | 0.004 | -1.61 | $7.6×10^{-5}$ |
| 8283 | ZNRF2P2 | 0.83 | 0.004 | 1.46 | $5.3×10^{-4}$ |
| 8284 | C12ORF43 | 0.30 | 0.004 | 0.18 | 0.155 |
| 8285 | TWF2 | 0.55 | 0.004 | 0.06 | 0.603 |
| 8286 | ZNF518B | -0.32 | 0.004 | -0.23 | 0.032 |
| 8287 | MIR663AHG | -1.67 | 0.004 | -1.50 | 0.073 |
| 8288 | ENSG00000272973.1 | 1.40 | 0.004 | 1.64 | 0.01 |
| 8289 | ENSG00000271150.1 | 1.64 | 0.004 | 2.06 | 0.01 |
| 8290 | ENSG00000280294.1 | -1.51 | 0.004 | -1.43 | 0.113 |
| 8291 | LIN52 | -0.99 | 0.004 | -0.17 | 0.297 |
| 8292 | DCAF8 | -0.22 | 0.004 | -0.24 | 0.015 |
| 8293 | LRRC40 | -0.32 | 0.004 | -0.41 | $5.0×10^{-4}$ |
| 8294 | SENP3-EIF4A1 | 1.53 | 0.004 | 2.40 | 0.007 |
| 8295 | ENSG00000267666.2 | 1.41 | 0.004 | 0.51 | 0.255 |
| 8296 | ODR4 | -0.53 | 0.004 | -0.11 | 0.493 |
| 8297 | ENSG00000232692.1 | 1.16 | 0.004 | 0.17 | 0.705 |

| Rank | Gene identifier | Versus all log2FC | Versus all q value | Versus healthy log2FC | Versus healthy q value |
| --- | --- | --- | --- | --- | --- |
| 8298 | TPD52L2 | -0.31 | 0.004 | -0.54 | $1.0×10^{-7}$ |
| 8299 | ENSG00000289390.1 | 1.07 | 0.004 | 1.39 | 0.021 |
| 8300 | NDUFB2-AS1 | 0.58 | 0.004 | 0.63 | 0.031 |
| 8301 | ENSG00000236263.1 | 0.57 | 0.004 | 0.65 | $1.2×10^{-4}$ |
| 8302 | TAF5 | -0.39 | 0.004 | -0.53 | 0.002 |
| 8303 | ASIC4 | 1.90 | 0.004 | 3.16 | 0.004 |
| 8304 | DOT1L | -0.83 | 0.004 | -0.42 | $4.3×10^{-4}$ |
| 8305 | ANXA8L1 | 1.83 | 0.004 | 2.04 | 0.049 |
| 8306 | GCOM1 | 1.44 | 0.004 | 1.32 | 0.073 |
| 8307 | ENSG00000205018.2 | -2.55 | 0.004 | -0.06 | 0.959 |
| 8308 | ENSG00000286805.1 | 1.67 | 0.004 | 2.56 | 0.004 |
| 8309 | NSUN2 | -0.48 | 0.004 | -0.12 | 0.228 |
| 8310 | CYB5D2 | 0.44 | 0.004 | 0.16 | 0.05 |
| 8311 | LINC01724 | 1.64 | 0.004 | 3.36 | $9.3×10^{-6}$ |
| 8312 | CHD7 | -1.11 | 0.004 | -0.67 | 0.052 |
| 8313 | TPMT | 0.36 | 0.004 | 0.48 | $1.8×10^{-4}$ |
| 8314 | KRT10 | 0.71 | 0.004 | 0.52 | 0.008 |
| 8315 | MICAL3 | -0.29 | 0.004 | -0.39 | 0.006 |
| 8316 | PRPF40B | 0.44 | 0.004 | 0.27 | 0.044 |
| 8317 | ENSG00000261542.1 | -1.00 | 0.004 | -1.38 | 0.016 |
| 8318 | ENSG00000263120.1 | 1.53 | 0.004 | 2.23 | $7.0×10^{-4}$ |
| 8319 | KIF18B | -1.07 | 0.004 | -1.73 | $4.7×10^{-6}$ |
| 8320 | DENND11 | -0.81 | 0.004 | -0.73 | $4.7×10^{-4}$ |
| 8321 | TRMT11 | -0.33 | 0.004 | -0.32 | 0.027 |
| 8322 | STRA6 | 1.43 | 0.004 | 2.05 | 0.016 |
| 8323 | SPC25 | -1.13 | 0.004 | -1.98 | $1.2×10^{-6}$ |
| 8324 | SNORA80B | 1.28 | 0.004 | 1.39 | 0.104 |
| 8325 | ENSG00000285932.1 | 1.85 | 0.004 | 1.95 | 0.032 |
| 8326 | ENSG00000222043.2 | 1.37 | 0.004 | 1.49 | 0.04 |
| 8327 | ANGPT1 | -1.10 | 0.004 | -0.51 | 0.051 |
| 8328 | ADRB1 | 1.59 | 0.004 | 1.17 | 0.203 |
| 8329 | ENSG00000283010.1 | 1.26 | 0.004 | 1.51 | 0.066 |
| 8330 | IGFBP1 | 1.72 | 0.004 | 2.11 | 0.023 |
| 8331 | CELSR1 | 1.02 | 0.004 | 0.61 | 0.175 |
| 8332 | HERC2 | -0.48 | 0.004 | -0.85 | $4.9×10^{-5}$ |
| 8333 | SH3RF2 | 1.00 | 0.004 | 1.46 | $4.0×10^{-5}$ |
| 8334 | FAM78B | -1.71 | 0.004 | -1.29 | 0.01 |
| 8335 | ENSG00000280407.3 | 1.39 | 0.004 | 1.11 | 0.18 |
| 8336 | ENSG00000258466.5 | 1.63 | 0.004 | 2.03 | 0.01 |
| 8337 | FCRL6 | 1.34 | 0.004 | 1.70 | 0.042 |
| 8338 | MICOS13 | 0.45 | 0.004 | 0.15 | 0.241 |
| 8339 | ERLEC1 | -0.23 | 0.004 | -0.22 | 0.01 |
| 8340 | HM13-IT1 | -1.23 | 0.004 | -1.24 | 0.043 |
| 8341 | PINK1-AS | 0.65 | 0.004 | 0.26 | 0.016 |
| 8342 | ENSG00000260261.2 | 0.83 | 0.004 | 0.81 | 0.033 |
| 8343 | HS3ST3B1 | -0.99 | 0.004 | -0.04 | 0.701 |
| 8344 | TIMP3 | -0.36 | 0.004 | -0.32 | $7.1×10^{-4}$ |
| 8345 | ZNF346 | -0.50 | 0.004 | -0.48 | 0.008 |
| 8346 | TSSC2 | -0.57 | 0.004 | -0.52 | $5.2×10^{-4}$ |
| 8347 | ELK4 | -0.49 | 0.004 | -0.24 | 0.051 |

| Rank | Gene identifier | Versus all log2FC | Versus all q value | Versus healthy log2FC | Versus healthy q value |
| --- | --- | --- | --- | --- | --- |
| 8348 | ENSG00000279168.2 | 1.72 | 0.004 | 1.23 | 0.091 |
| 8349 | PCID2 | -0.45 | 0.004 | -0.42 | $8.8×10^{-4}$ |
| 8350 | DHFR | 0.47 | 0.004 | 0.21 | 0.014 |
| 8351 | TEX2 | 0.41 | 0.004 | 0.05 | 0.61 |
| 8352 | ITPK1 | 0.36 | 0.004 | 0.10 | 0.224 |
| 8353 | ENSG00000232807.2 | 0.91 | 0.004 | 1.12 | 0.019 |
| 8354 | MRPL36 | 0.39 | 0.004 | 0.50 | $5.1×10^{-5}$ |
| 8355 | NAT10 | -0.38 | 0.004 | -0.34 | $7.1×10^{-4}$ |
| 8356 | OPN3 | 0.57 | 0.004 | 0.01 | 0.974 |
| 8357 | ENSG00000250899.3 | -0.68 | 0.004 | -0.42 | 0.209 |
| 8358 | SLC25A40 | -0.44 | 0.004 | -0.74 | 0.002 |
| 8359 | TMEM98 | 0.51 | 0.004 | 0.28 | 0.002 |
| 8360 | AHCTF1P1 | -0.89 | 0.004 | -0.45 | 0.43 |
| 8361 | NSMCE1-DT | 1.31 | 0.004 | 2.28 | 0.002 |
| 8362 | FRMD4A | -0.71 | 0.004 | -0.21 | 0.043 |
| 8363 | KEAP1 | -0.49 | 0.004 | -0.50 | $1.3×10^{-5}$ |
| 8364 | CCNT1 | 0.44 | 0.004 | 0.74 | $7.9×10^{-7}$ |
| 8365 | BCL10 | 0.50 | 0.004 | 0.57 | $4.9×10^{-4}$ |
| 8366 | ADRM1 | 0.31 | 0.004 | 0.46 | 0.006 |
| 8367 | GEMIN4 | 0.38 | 0.004 | 0.21 | 0.025 |
| 8368 | SERPINF2 | 1.44 | 0.004 | 2.92 | $3.8×10^{-4}$ |
| 8369 | FAF2 | -0.26 | 0.004 | -0.20 | 0.012 |
| 8370 | SDE2 | 0.66 | 0.004 | 1.05 | $9.4×10^{-7}$ |
| 8371 | ERMN | 1.85 | 0.004 | 2.02 | 0.021 |
| 8372 | ENSG00000250397.2 | 1.39 | 0.004 | 2.27 | 0.003 |
| 8373 | PLEKHO1 | 0.31 | 0.004 | 0.17 | 0.111 |
| 8374 | EIF1B | 0.83 | 0.004 | 1.22 | $8.4×10^{-7}$ |
| 8375 | ENSG00000288759.1 | 1.37 | 0.004 | 1.37 | 0.053 |
| 8376 | TBC1D31 | -0.36 | 0.004 | -0.31 | 0.066 |
| 8377 | PIM3 | -0.78 | 0.004 | -0.13 | 0.128 |
| 8378 | SLCO3A1 | -1.12 | 0.004 | -0.74 | $3.4×10^{-4}$ |
| 8379 | KIF23 | -0.68 | 0.004 | -1.21 | $1.5×10^{-6}$ |
| 8380 | ORC1 | -0.88 | 0.004 | -0.87 | $8.3×10^{-4}$ |
| 8381 | ZNF132-DT | 1.16 | 0.004 | 0.86 | 0.018 |
| 8382 | DND1P1 | -1.25 | 0.004 | -1.43 | 0.017 |
| 8383 | ENSG00000232377.1 | 1.72 | 0.004 | 2.98 | $1.8×10^{-4}$ |
| 8384 | HSF4 | 0.67 | 0.004 | 0.64 | $1.1×10^{-4}$ |
| 8385 | CENPN | 0.40 | 0.004 | 0.41 | $3.1×10^{-4}$ |
| 8386 | HEATR5A | -0.51 | 0.004 | -0.96 | $1.0×10^{-4}$ |
| 8387 | CEACAM16-AS1 | 1.51 | 0.004 | 2.72 | $8.6×10^{-4}$ |
| 8388 | ENSG00000255710.2 | -1.74 | 0.004 | -1.09 | 0.254 |
| 8389 | ZNF101 | -0.38 | 0.004 | -0.30 | 0.046 |
| 8390 | NXT2 | 0.50 | 0.004 | 0.78 | $1.6×10^{-5}$ |
| 8391 | ENSG00000272342.1 | 1.49 | 0.004 | 0.93 | 0.112 |
| 8392 | GTPBP8 | 0.27 | 0.004 | 0.11 | 0.429 |
| 8393 | ENSG00000289224.1 | 0.74 | 0.004 | -0.01 | 0.98 |
| 8394 | ELL3 | 1.27 | 0.004 | 1.05 | $3.4×10^{-5}$ |
| 8395 | DDX27 | -0.39 | 0.004 | -0.21 | 0.014 |
| 8396 | NAPRT | -0.73 | 0.004 | -0.87 | $1.9×10^{-6}$ |
| 8397 | GPR75 | -1.13 | 0.004 | -0.53 | 0.261 |

| Rank | Gene identifier | Versus all log2FC | Versus all q value | Versus healthy log2FC | Versus healthy q value |
| --- | --- | --- | --- | --- | --- |
| 8398 | TARS3 | -0.42 | 0.004 | -0.68 | $2.9×10^{-5}$ |
| 8399 | IL4R | -0.71 | 0.004 | -0.13 | 0.183 |
| 8400 | GATA2 | 0.47 | 0.004 | 0.50 | 0.008 |
| 8401 | DTWD2 | -0.52 | 0.004 | -0.78 | $4.9×10^{-4}$ |
| 8402 | ENSG00000258317.1 | 1.46 | 0.004 | 2.40 | $2.8×10^{-4}$ |
| 8403 | H4C8 | 1.20 | 0.004 | 2.17 | $9.3×10^{-7}$ |
| 8404 | RPL38 | 0.28 | 0.004 | 0.50 | $8.5×10^{-4}$ |
| 8405 | COPZ1 | 0.26 | 0.004 | 0.09 | 0.244 |
| 8406 | DCTN5 | -0.33 | 0.004 | -0.54 | $1.0×10^{-4}$ |
| 8407 | SERHL2 | 1.05 | 0.004 | 0.06 | 0.791 |
| 8408 | ZNF597 | 0.47 | 0.004 | 0.89 | $5.5×10^{-5}$ |
| 8409 | SFMBT1 | -0.86 | 0.004 | -0.54 | 0.006 |
| 8410 | WDR64 | -1.45 | 0.004 | -1.63 | 0.032 |
| 8411 | ENSG00000237356.7 | -0.74 | 0.004 | -0.90 | 0.039 |
| 8412 | NAIP | -0.84 | 0.004 | -1.32 | $3.2×10^{-5}$ |
| 8413 | ENSG00000289511.1 | 0.88 | 0.004 | 0.98 | 0.03 |
| 8414 | HES6 | 0.80 | 0.004 | 1.36 | $4.8×10^{-5}$ |
| 8415 | ENSG00000268643.2 | 2.16 | 0.004 | 2.07 | 0.112 |
| 8416 | ENSG00000287502.1 | 1.44 | 0.004 | 2.27 | 0.001 |
| 8417 | HSPB2-C11ORF52 | 2.07 | 0.004 | 3.33 | 0.004 |
| 8418 | ENSG00000272156.1 | -1.33 | 0.004 | -1.75 | 0.007 |
| 8419 | ENSG00000275120.3 | 0.58 | 0.004 | 0.22 | 0.221 |
| 8420 | FOXD4L1 | 1.78 | 0.004 | 1.78 | 0.039 |
| 8421 | DCST2 | 1.33 | 0.004 | 1.26 | 0.039 |
| 8422 | ENSG00000268655.2 | 2.02 | 0.004 | 4.24 | $9.7×10^{-7}$ |
| 8423 | TM7SF2 | 0.92 | 0.004 | 0.35 | 0.081 |
| 8424 | PPIE | 0.30 | 0.004 | 0.25 | 0.02 |
| 8425 | ENSG00000239969.6 | -1.77 | 0.004 | -1.57 | 0.185 |
| 8426 | DAB2IP | -0.55 | 0.004 | -0.28 | 0.075 |
| 8427 | KLHDC9 | 1.05 | 0.004 | -0.04 | 0.857 |
| 8428 | TMPRSS11A | 1.21 | 0.004 | 1.52 | 0.016 |
| 8429 | E2F3P2 | 1.48 | 0.004 | 1.86 | 0.016 |
| 8430 | ENSG00000224114.1 | 0.61 | 0.004 | 1.11 | 0.002 |
| 8431 | RPL35A | 0.29 | 0.004 | 0.39 | 0.002 |
| 8432 | UHRF2 | -0.44 | 0.004 | -0.28 | 0.001 |
| 8433 | FBXO27 | 0.65 | 0.004 | 0.75 | $6.7×10^{-5}$ |
| 8434 | PGAM1P2 | 1.52 | 0.004 | 2.45 | $5.2×10^{-4}$ |
| 8435 | INTS6L | -0.89 | 0.004 | -0.75 | $4.4×10^{-4}$ |
| 8436 | EXOSC5 | 0.57 | 0.004 | 0.35 | 0.035 |
| 8437 | ENSG00000280278.1 | 2.14 | 0.004 | 3.43 | $1.2×10^{-5}$ |
| 8438 | LRRFIP1P1 | -0.79 | 0.004 | -0.63 | 0.025 |
| 8439 | NR1D2 | -0.70 | 0.004 | -0.63 | $9.6×10^{-4}$ |
| 8440 | ENSG00000287014.1 | 1.75 | 0.004 | 2.51 | 0.001 |
| 8441 | ESYT2 | -0.41 | 0.004 | -0.51 | $1.4×10^{-4}$ |
| 8442 | RRAGAP1-AS1 | 1.38 | 0.004 | 1.70 | 0.056 |
| 8443 | ENSG00000288096.1 | 1.31 | 0.004 | 1.31 | 0.081 |
| 8444 | CPS1 | -0.83 | 0.004 | -1.25 | $9.4×10^{-6}$ |
| 8445 | RPS8 | 0.35 | 0.004 | 0.18 | 0.073 |
| 8446 | NPHS1 | 2.02 | 0.004 | 3.97 | $4.6×10^{-5}$ |
| 8447 | NOC3L | -0.96 | 0.004 | -0.32 | 0.002 |

| Rank | Gene identifier | Versus all log2FC | Versus all q value | Versus healthy log2FC | Versus healthy q value |
| --- | --- | --- | --- | --- | --- |
| 8448 | TTLL5 | -0.49 | 0.004 | -0.96 | $6.9×10^{-6}$ |
| 8449 | ENSG00000289147.1 | 1.60 | 0.004 | 1.69 | 0.044 |
| 8450 | LCP2 | -3.03 | 0.004 | -0.66 | 0.308 |
| 8451 | NEMP2 | -0.36 | 0.004 | -0.24 | 0.099 |
| 8452 | ENSG00000249456.1 | -0.57 | 0.004 | -0.25 | 0.307 |
| 8453 | TMEM89 | 1.69 | 0.004 | 2.63 | $8.6×10^{-4}$ |
| 8454 | C10ORF88B | 1.39 | 0.004 | 1.41 | 0.034 |
| 8455 | ENSG00000250658.1 | -1.57 | 0.004 | -1.33 | 0.099 |
| 8456 | ENSG00000272551.1 | 0.88 | 0.004 | 0.41 | 0.36 |
| 8457 | ENSG00000255495.1 | -0.69 | 0.004 | -0.99 | $2.9×10^{-4}$ |
| 8458 | SLC12A9 | -0.66 | 0.004 | -0.62 | $5.7×10^{-6}$ |
| 8459 | WASL-DT | 0.42 | 0.004 | 0.69 | 0.014 |
| 8460 | LINC01054 | 1.38 | 0.004 | 1.95 | 0.004 |
| 8461 | ENSG00000271367.1 | 1.65 | 0.005 | 0.53 | 0.585 |
| 8462 | MACO1 | -0.30 | 0.005 | -0.38 | 0.003 |
| 8463 | ENSG00000287485.1 | -1.86 | 0.005 | -0.78 | 0.244 |
| 8464 | MAGEF1 | 0.48 | 0.005 | 0.41 | $3.9×10^{-4}$ |
| 8465 | ZNF568 | -0.39 | 0.005 | -0.55 | $7.3×10^{-4}$ |
| 8466 | NUDT16L2P | 0.87 | 0.005 | 0.95 | 0.001 |
| 8467 | PRRT1 | 1.00 | 0.005 | 0.32 | 0.014 |
| 8468 | SIRT7 | 0.28 | 0.005 | 0.44 | 0.011 |
| 8469 | ANKRD36B | -0.59 | 0.005 | -0.56 | 0.017 |
| 8470 | CASKIN2 | 0.36 | 0.005 | 0.35 | 0.005 |
| 8471 | ENTPD3 | 1.49 | 0.005 | 1.93 | 0.007 |
| 8472 | ENSG00000159239.13 | 1.41 | 0.005 | 1.83 | $4.4×10^{-4}$ |
| 8473 | LINC02012 | 1.60 | 0.005 | 1.95 | 0.026 |
| 8474 | IL9RP3 | 1.51 | 0.005 | 2.42 | 0.001 |
| 8475 | COMMD7 | -0.35 | 0.005 | -0.66 | $4.6×10^{-6}$ |
| 8476 | MAP3K1 | -0.43 | 0.005 | -0.41 | 0.037 |
| 8477 | PTK2B | -0.99 | 0.005 | -0.81 | $3.3×10^{-5}$ |
| 8478 | CORO1B | 0.48 | 0.005 | 0.13 | 0.188 |
| 8479 | ENSG00000270919.1 | 2.14 | 0.005 | 3.36 | 0.001 |
| 8480 | CASC3 | -0.24 | 0.005 | -0.19 | 0.028 |
| 8481 | RPS2P5 | 0.46 | 0.005 | 0.40 | 0.006 |
| 8482 | ENSG00000264968.1 | 1.60 | 0.005 | 1.81 | 0.071 |
| 8483 | PPIH | 0.27 | 0.005 | 0.23 | 0.038 |
| 8484 | ENSG00000288767.1 | 1.53 | 0.005 | 1.79 | 0.005 |
| 8485 | THOC7 | -0.30 | 0.005 | -0.37 | $3.3×10^{-4}$ |
| 8486 | HKDC1 | 1.68 | 0.005 | 2.24 | 0.002 |
| 8487 | ENSG00000226332.2 | -1.23 | 0.005 | -1.09 | 0.043 |
| 8488 | ENSG00000287824.1 | 1.67 | 0.005 | 2.45 | 0.001 |
| 8489 | ATP10A | -1.15 | 0.005 | -0.96 | $6.0×10^{-6}$ |
| 8490 | KHDC4 | -0.50 | 0.005 | -0.13 | 0.316 |
| 8491 | GOLGA8R | 0.99 | 0.005 | 0.44 | 0.059 |
| 8492 | LINC01752 | -1.59 | 0.005 | -0.75 | 0.386 |
| 8493 | IRF5 | -2.22 | 0.005 | -1.27 | 0.216 |
| 8494 | CAV2 | 0.41 | 0.005 | 0.19 | 0.062 |
| 8495 | ENSG00000286687.1 | 1.43 | 0.005 | 1.78 | 0.025 |
| 8496 | CAPS2 | -0.48 | 0.005 | -0.53 | 0.031 |
| 8497 | TERF1 | -0.26 | 0.005 | -0.08 | 0.395 |

| Rank | Gene identifier | Versus all log2FC | Versus all q value | Versus healthy log2FC | Versus healthy q value |
| --- | --- | --- | --- | --- | --- |
| 8498 | USP49 | -0.57 | 0.005 | -0.02 | 0.928 |
| 8499 | LINC00222 | 1.64 | 0.005 | 2.04 | 0.002 |
| 8500 | ALG13 | -0.52 | 0.005 | -0.36 | 0.004 |
| 8501 | KRT19 | 0.98 | 0.005 | 0.25 | 0.473 |
| 8502 | SLC25A21-AS1 | 0.85 | 0.005 | 0.57 | 0.08 |
| 8503 | ASB1 | 0.50 | 0.005 | 0.59 | $1.8×10^{-7}$ |
| 8504 | KAZN | -0.59 | 0.005 | -0.70 | $4.3×10^{-4}$ |
| 8505 | LINC02006 | 1.58 | 0.005 | 2.02 | 0.015 |
| 8506 | C18ORF32 | 0.38 | 0.005 | 0.21 | 0.115 |
| 8507 | LINC02873 | 1.49 | 0.005 | 1.49 | 0.059 |
| 8508 | TMEM11 | 0.33 | 0.005 | 0.49 | 0.001 |
| 8509 | ENSG00000285584.3 | 1.99 | 0.005 | 2.54 | 0.008 |
| 8510 | EBI3 | 2.23 | 0.005 | 4.15 | $2.0×10^{-6}$ |
| 8511 | ENSG00000287262.1 | 1.09 | 0.005 | 1.02 | 0.026 |
| 8512 | ENSG00000258461.5 | -1.43 | 0.005 | -0.33 | 0.268 |
| 8513 | CEBPE | 1.81 | 0.005 | 2.35 | 0.01 |
| 8514 | ENSG00000196696.13 | -0.43 | 0.005 | -0.10 | 0.7 |
| 8515 | ZNF786 | 0.47 | 0.005 | 0.12 | 0.389 |
| 8516 | CHCHD5 | 0.30 | 0.005 | 0.20 | 0.099 |
| 8517 | ENSG00000274265.5 | -0.97 | 0.005 | -0.52 | 0.007 |
| 8518 | CDC42BPB | -0.38 | 0.005 | -0.60 | $3.7×10^{-6}$ |
| 8519 | ENSG00000260830.1 | 1.43 | 0.005 | 1.76 | 0.034 |
| 8520 | RBM22 | 0.37 | 0.005 | 0.57 | $4.1×10^{-6}$ |
| 8521 | TAT | -1.62 | 0.005 | -1.21 | 0.131 |
| 8522 | TULP4 | -0.66 | 0.005 | -0.55 | 0.004 |
| 8523 | LRP2 | -3.86 | 0.005 | -0.70 | 0.227 |
| 8524 | ENSG00000289402.1 | 1.05 | 0.005 | 0.67 | 0.093 |
| 8525 | ENSG00000248991.2 | 1.16 | 0.005 | 1.55 | 0.014 |
| 8526 | ENSG00000261226.1 | -2.09 | 0.005 | -1.19 | 0.124 |
| 8527 | MTA3 | -0.63 | 0.005 | -0.78 | $1.1×10^{-4}$ |
| 8528 | PARD6B | 1.23 | 0.005 | 2.42 | $6.0×10^{-4}$ |
| 8529 | MAGIX | 0.59 | 0.005 | 0.21 | 0.452 |
| 8530 | MYLPF | 1.31 | 0.005 | 1.38 | 0.042 |
| 8531 | SNHG15 | 1.03 | 0.005 | 2.10 | $4.3×10^{-5}$ |
| 8532 | ZNF738 | -0.46 | 0.005 | -0.41 | 0.042 |
| 8533 | HEY2 | 2.24 | 0.005 | 3.14 | 0.063 |
| 8534 | NFYC-AS1 | 0.88 | 0.005 | 1.83 | 0.002 |
| 8535 | PHLPP1 | -1.02 | 0.005 | -0.89 | $3.8×10^{-5}$ |
| 8536 | GPR173 | -0.68 | 0.005 | -1.10 | $1.4×10^{-6}$ |
| 8537 | RNF8 | 0.47 | 0.005 | 0.57 | $4.8×10^{-5}$ |
| 8538 | ZNF470-DT | -1.34 | 0.005 | -0.75 | 0.163 |
| 8539 | STK32A | 0.78 | 0.005 | 0.55 | 0.034 |
| 8540 | CTAGE11P | 1.45 | 0.005 | 1.85 | 0.017 |
| 8541 | ENSG00000218565.2 | 1.90 | 0.005 | 3.82 | $3.6×10^{-5}$ |
| 8542 | STX17 | -0.98 | 0.005 | -0.57 | 0.005 |
| 8543 | TMEM14B | 0.32 | 0.005 | 0.09 | 0.294 |
| 8544 | METRN | 0.45 | 0.005 | 0.11 | 0.303 |
| 8545 | ENSG00000274717.1 | 1.55 | 0.005 | 2.47 | $7.0×10^{-4}$ |
| 8546 | FRS2 | -0.39 | 0.005 | -0.12 | 0.33 |
| 8547 | BBS1 | 0.37 | 0.005 | 0.19 | 0.072 |

| Rank | Gene identifier | Versus all log2FC | Versus all q value | Versus healthy log2FC | Versus healthy q value |
| --- | --- | --- | --- | --- | --- |
| 8548 | ENSG00000225111.2 | 1.63 | 0.005 | 1.24 | 0.088 |
| 8549 | FGD6 | -0.82 | 0.005 | -1.27 | $1.2×10^{-4}$ |
| 8550 | ARL13B | -0.46 | 0.005 | -0.41 | 0.002 |
| 8551 | ENSG00000270490.1 | 1.46 | 0.005 | 0.77 | 0.324 |
| 8552 | SLC9A6 | -0.55 | 0.005 | -0.89 | $3.3×10^{-5}$ |
| 8553 | TM4SF1-AS1 | 1.60 | 0.005 | 2.09 | 0.011 |
| 8554 | SIRT5 | -0.48 | 0.005 | -0.48 | 0.005 |
| 8555 | EIF2AK2 | -1.37 | 0.005 | -0.76 | $1.8×10^{-4}$ |
| 8556 | MGAT5B | 0.77 | 0.005 | 0.31 | 0.303 |
| 8557 | CYP2D6 | -1.60 | 0.005 | 0.08 | 0.93 |
| 8558 | PPIL1 | 0.58 | 0.005 | 0.69 | $3.0×10^{-4}$ |
| 8559 | SHISA4 | 0.42 | 0.005 | 0.32 | 0.005 |
| 8560 | ENSG00000240695.1 | 1.49 | 0.005 | 2.46 | 0.002 |
| 8561 | H2AZ2 | 0.61 | 0.005 | 0.19 | 0.101 |
| 8562 | CCNYL1 | -0.60 | 0.005 | -0.31 | 0.004 |
| 8563 | ENSG00000287185.1 | 1.25 | 0.005 | 1.70 | 0.015 |
| 8564 | ADGRG6 | 1.01 | 0.005 | 0.62 | 0.009 |
| 8565 | KDM2A | -0.56 | 0.005 | -0.09 | 0.287 |
| 8566 | BUD13P1 | 1.73 | 0.005 | 2.44 | 0.004 |
| 8567 | ANGPT4 | 1.51 | 0.005 | 1.79 | 0.025 |
| 8568 | ENSG00000262412.1 | 1.53 | 0.005 | 0.51 | 0.538 |
| 8569 | CALML4 | 1.19 | 0.005 | 1.45 | 0.049 |
| 8570 | ENSG00000246203.2 | 0.94 | 0.005 | 1.19 | $6.2×10^{-5}$ |
| 8571 | PLEKHG1 | 0.51 | 0.005 | 0.48 | 0.024 |
| 8572 | OPN4 | 2.03 | 0.005 | 2.03 | 0.116 |
| 8573 | ENSG00000269397.1 | 1.61 | 0.005 | 1.81 | 0.039 |
| 8574 | TCP11L2 | -0.74 | 0.005 | -0.57 | $8.8×10^{-4}$ |
| 8575 | RPS4XP6 | 1.37 | 0.005 | 1.46 | 0.044 |
| 8576 | ENSG00000267040.7 | -0.57 | 0.005 | -0.60 | 0.015 |
| 8577 | LRCOL1 | 1.61 | 0.005 | 2.34 | 0.001 |
| 8578 | ENSG00000288761.1 | 1.60 | 0.005 | 1.80 | 0.044 |
| 8579 | N4BP2L1 | 1.01 | 0.005 | 1.31 | $6.1×10^{-5}$ |
| 8580 | CCDC74B | 0.82 | 0.005 | 0.23 | 0.1 |
| 8581 | FAM66D | 0.70 | 0.005 | 0.24 | 0.183 |
| 8582 | FAM53A | 0.69 | 0.005 | 0.38 | 0.039 |
| 8583 | ROCR | 1.54 | 0.005 | 1.50 | 0.066 |
| 8584 | TEKT3 | 1.29 | 0.005 | 1.71 | 0.021 |
| 8585 | ZFPM2 | -1.67 | 0.005 | -0.64 | 0.046 |
| 8586 | NFIX | -0.69 | 0.005 | -1.14 | $4.2×10^{-6}$ |
| 8587 | HOMEZ | 0.38 | 0.005 | 0.31 | 0.028 |
| 8588 | RFTN2 | -1.14 | 0.005 | -1.45 | $2.9×10^{-5}$ |
| 8589 | ENSG00000226380.9 | -1.30 | 0.005 | -0.54 | 0.149 |
| 8590 | MUC20-OT1 | -0.48 | 0.005 | -0.30 | 0.09 |
| 8591 | MDP1 | 0.48 | 0.005 | 0.17 | 0.223 |
| 8592 | NEXN-AS1 | 0.93 | 0.005 | 1.04 | 0.019 |
| 8593 | P3H4 | 0.50 | 0.005 | 0.15 | 0.257 |
| 8594 | POLR2B | -0.36 | 0.005 | -0.61 | $1.9×10^{-5}$ |
| 8595 | SERPINB6 | 0.25 | 0.005 | 0.13 | 0.168 |
| 8596 | TMEM33 | -0.55 | 0.005 | -0.25 | 0.002 |
| 8597 | ENSG00000272720.1 | 0.99 | 0.005 | 1.03 | 0.038 |

| Rank | Gene identifier | Versus all log2FC | Versus all q value | Versus healthy log2FC | Versus healthy q value |
| --- | --- | --- | --- | --- | --- |
| 8598 | ENSG00000271871.1 | 1.63 | 0.005 | 2.72 | 0.002 |
| 8599 | SMG1P3 | -1.08 | 0.005 | -0.38 | 0.087 |
| 8600 | NDUFA3 | 0.34 | 0.005 | 0.35 | 0.016 |
| 8601 | SREK1IP1 | -0.26 | 0.005 | -0.41 | $6.7×10^{-5}$ |
| 8602 | CYTL1 | 1.93 | 0.005 | 2.10 | 0.032 |
| 8603 | IPMK | -0.75 | 0.005 | -0.48 | $9.8×10^{-4}$ |
| 8604 | FBXW4 | -0.32 | 0.005 | -0.34 | 0.015 |
| 8605 | ENSG00000288773.1 | 1.73 | 0.005 | 2.61 | $3.8×10^{-4}$ |
| 8606 | ENSG00000248015.7 | 0.78 | 0.005 | 0.59 | 0.152 |
| 8607 | ENSG00000259915.2 | 1.74 | 0.005 | 2.43 | 0.009 |
| 8608 | ENSG00000270640.1 | 1.64 | 0.005 | 2.36 | 0.002 |
| 8609 | NPIPB6 | 1.90 | 0.005 | 3.34 | $5.8×10^{-4}$ |
| 8610 | ENSG00000218416.4 | -1.66 | 0.005 | -1.55 | 0.039 |
| 8611 | GALNT5 | 0.92 | 0.005 | 0.21 | 0.091 |
| 8612 | MAN2A2 | 0.39 | 0.005 | 0.15 | 0.171 |
| 8613 | REPS1 | -0.49 | 0.005 | -0.47 | $6.6×10^{-5}$ |
| 8614 | SMCO4 | 0.44 | 0.005 | 0.26 | 0.114 |
| 8615 | HK1 | -0.30 | 0.005 | -0.52 | $2.1×10^{-6}$ |
| 8616 | AIP | 0.56 | 0.005 | 0.25 | 0.007 |
| 8617 | DUSP5 | -1.08 | 0.005 | -0.49 | $4.5×10^{-6}$ |
| 8618 | YARS2 | -0.39 | 0.005 | -0.30 | 0.02 |
| 8619 | WDR25 | -0.74 | 0.005 | -0.21 | 0.064 |
| 8620 | PTGS1 | 0.46 | 0.005 | 0.43 | 0.003 |
| 8621 | ENSG00000282602.1 | 1.38 | 0.005 | 1.94 | 0.018 |
| 8622 | UBE2F | -0.56 | 0.005 | -0.38 | $3.1×10^{-4}$ |
| 8623 | SH3PXD2A | -0.54 | 0.005 | -0.25 | 0.174 |
| 8624 | ENSG00000280107.1 | 1.64 | 0.005 | 2.33 | 0.004 |
| 8625 | NTN5 | 1.32 | 0.005 | 1.11 | 0.167 |
| 8626 | ZC3H15 | -0.45 | 0.005 | -0.21 | 0.006 |
| 8627 | TECPR1 | -0.52 | 0.005 | -0.84 | $7.3×10^{-7}$ |
| 8628 | ENSG00000225905.1 | 1.51 | 0.005 | 0.69 | 0.471 |
| 8629 | INTS7 | -0.37 | 0.005 | -0.40 | 0.007 |
| 8630 | BIK | 2.07 | 0.005 | 3.48 | $3.7×10^{-4}$ |
| 8631 | APLP2 | 0.23 | 0.005 | 0.22 | $1.6×10^{-4}$ |
| 8632 | KIRREL1 | -0.38 | 0.005 | -0.34 | $2.4×10^{-4}$ |
| 8633 | PRORSD1P | 0.97 | 0.005 | 1.60 | 0.012 |
| 8634 | ENSG00000272158.1 | -1.67 | 0.005 | -1.08 | 0.273 |
| 8635 | MAP3K2 | -0.24 | 0.005 | -0.29 | 0.007 |
| 8636 | ENSG00000288095.1 | 1.16 | 0.005 | 0.41 | 0.454 |
| 8637 | MAP2 | -1.11 | 0.005 | -0.42 | 0.062 |
| 8638 | RPL12 | 0.36 | 0.005 | 0.22 | 0.05 |
| 8639 | RPSA | 0.48 | 0.005 | 0.11 | 0.318 |
| 8640 | RN7SL473P | 1.70 | 0.005 | 2.93 | $2.9×10^{-5}$ |
| 8641 | ADGRF3 | 1.11 | 0.005 | 1.83 | 0.004 |
| 8642 | ANKRD16 | -0.46 | 0.005 | -0.56 | 0.001 |
| 8643 | CAMTA1-IT1 | 1.47 | 0.005 | 1.48 | 0.089 |
| 8644 | RAB39A | -2.13 | 0.005 | -0.77 | 0.331 |
| 8645 | IRX5 | 0.49 | 0.005 | 0.24 | 0.113 |
| 8646 | LINC01303 | 1.28 | 0.005 | 2.00 | 0.003 |
| 8647 | TRAM2-AS1 | 0.53 | 0.005 | 0.19 | 0.132 |

| Rank | Gene identifier | Versus all log2FC | Versus all q value | Versus healthy log2FC | Versus healthy q value |
| --- | --- | --- | --- | --- | --- |
| 8648 | LINC02697 | 1.62 | 0.005 | 1.60 | 0.012 |
| 8649 | ENSG00000285966.1 | 1.52 | 0.005 | 2.58 | $1.2×10^{-4}$ |
| 8650 | SMPDL3A | 0.40 | 0.005 | 0.46 | 0.001 |
| 8651 | TRNT1 | -0.60 | 0.005 | -0.18 | 0.155 |
| 8652 | LINC02259 | 1.58 | 0.005 | 2.36 | 0.001 |
| 8653 | NLRC5 | -1.56 | 0.005 | -0.68 | $1.1×10^{-4}$ |
| 8654 | ENSG00000288040.1 | 1.46 | 0.005 | 2.58 | $4.9×10^{-4}$ |
| 8655 | ALX4 | 1.67 | 0.005 | 0.83 | 0.149 |
| 8656 | MTATP8P1 | 1.42 | 0.005 | 1.27 | 0.119 |
| 8657 | ENSG00000273080.1 | 1.16 | 0.005 | 0.67 | 0.219 |
| 8658 | PPIAL4A | 1.51 | 0.005 | 1.49 | 0.1 |
| 8659 | MAD2L1BP | 0.56 | 0.005 | 0.96 | $3.1×10^{-5}$ |
| 8660 | NGFR | 1.31 | 0.005 | 1.99 | 0.003 |
| 8661 | ADGRB2 | 0.89 | 0.005 | 0.36 | 0.025 |
| 8662 | MTCO2P22 | 1.24 | 0.005 | 0.85 | 0.085 |
| 8663 | POLRMTP1 | 0.63 | 0.005 | 1.01 | 0.019 |
| 8664 | ALKBH8 | -0.39 | 0.005 | -0.50 | $3.4×10^{-4}$ |
| 8665 | ADCK2 | 0.62 | 0.005 | -0.01 | 0.906 |
| 8666 | TRGV7 | 1.12 | 0.005 | 2.07 | $9.7×10^{-4}$ |
| 8667 | STUB1 | 0.40 | 0.005 | 0.14 | 0.163 |
| 8668 | WDR86 | -1.88 | 0.005 | -0.95 | 0.216 |
| 8669 | SYTL2 | 0.64 | 0.005 | 0.30 | 0.096 |
| 8670 | SNHG22 | 1.14 | 0.005 | 2.53 | $6.2×10^{-4}$ |
| 8671 | JAK2 | -1.44 | 0.005 | -0.81 | $3.4×10^{-4}$ |
| 8672 | FGFR1 | -0.71 | 0.005 | -0.18 | 0.004 |
| 8673 | KCNT2 | -2.66 | 0.005 | -1.25 | $4.7×10^{-4}$ |
| 8674 | DAP3 | -0.20 | 0.005 | -0.32 | $5.5×10^{-5}$ |
| 8675 | AP3S1 | -0.39 | 0.005 | -0.44 | $5.9×10^{-5}$ |
| 8676 | HTD2 | 0.55 | 0.005 | 0.65 | 0.062 |
| 8677 | C1QTNF7 | 1.32 | 0.005 | 0.80 | 0.107 |
| 8678 | ZSWIM1 | 0.45 | 0.006 | 0.36 | 0.001 |
| 8679 | ENSG00000288804.1 | -1.74 | 0.006 | -1.29 | 0.082 |
| 8680 | ENSG00000255339.6 | 0.69 | 0.006 | 0.39 | 0.301 |
| 8681 | NOM1 | -0.31 | 0.006 | -0.09 | 0.425 |
| 8682 | E4F1 | 0.47 | 0.006 | 0.23 | 0.014 |
| 8683 | MCL1 | -0.85 | 0.006 | -0.06 | 0.417 |
| 8684 | H2BC12 | 0.45 | 0.006 | 0.80 | $4.6×10^{-5}$ |
| 8685 | CDC20 | -0.60 | 0.006 | -0.96 | $2.4×10^{-5}$ |
| 8686 | ENSG00000273305.1 | 0.83 | 0.006 | 0.47 | 0.294 |
| 8687 | LEPROT | 0.23 | 0.006 | 0.20 | 0.004 |
| 8688 | LATS2 | -0.51 | 0.006 | -0.07 | 0.484 |
| 8689 | HIBADH | -0.42 | 0.006 | -0.73 | $1.4×10^{-4}$ |
| 8690 | ENSG00000273403.1 | 1.70 | 0.006 | 2.05 | 0.022 |
| 8691 | TANK | -0.37 | 0.006 | -0.14 | 0.181 |
| 8692 | MGAT4EP | 1.51 | 0.006 | 1.35 | 0.195 |
| 8693 | C2ORF42 | -0.29 | 0.006 | -0.22 | 0.119 |
| 8694 | GTF3C2 | -0.41 | 0.006 | -0.69 | $1.1×10^{-5}$ |
| 8695 | HSPB7 | 0.70 | 0.006 | 0.52 | 0.025 |
| 8696 | DLX5 | 1.94 | 0.006 | 2.91 | $9.9×10^{-4}$ |
| 8697 | SRRM5 | 1.31 | 0.006 | 2.17 | 0.003 |

| Rank | Gene identifier | Versus all log2FC | Versus all q value | Versus healthy log2FC | Versus healthy q value |
|---|---|---|---|---|---|
| 8698 | FBXO16 | 1.25 | 0.006 | -0.04 | 0.921 |
| 8699 | ENSG00000288573.2 | 1.38 | 0.006 | 2.07 | 0.008 |
| 8700 | SULT1A2 | 1.48 | 0.006 | 1.22 | 0.133 |
| 8701 | ENSG00000267740.5 | 0.93 | 0.006 | 1.75 | 0.012 |
| 8702 | ENSG00000286619.1 | -0.70 | 0.006 | -0.14 | 0.589 |
| 8703 | ZNF480 | -0.41 | 0.006 | -0.21 | 0.063 |
| 8704 | ENSG00000230021.10 | -1.03 | 0.006 | -0.35 | 0.444 |
| 8705 | SH3BGR | 0.99 | 0.006 | 0.50 | 0.02 |
| 8706 | SV2B | -1.83 | 0.006 | -0.26 | 0.746 |
| 8707 | TRAF3IP2 | -0.61 | 0.006 | -0.34 | 0.003 |
| 8708 | TMEM231P1 | 1.29 | 0.006 | 1.21 | 0.139 |
| 8709 | ENSG00000262312.2 | 1.60 | 0.006 | 2.93 | $1.1×10^{-4}$ |
| 8710 | CKS1B | 0.46 | 0.006 | 0.52 | 0.003 |
| 8711 | SLC25A46 | -0.46 | 0.006 | -0.76 | $2.5×10^{-5}$ |
| 8712 | ENSG00000284686.1 | -1.42 | 0.006 | -1.06 | 0.073 |
| 8713 | ZNF777 | 0.35 | 0.006 | 0.39 | 0.002 |
| 8714 | GSTA4 | 0.77 | 0.006 | 0.09 | 0.537 |
| 8715 | ENSG00000254910.1 | 1.20 | 0.006 | 0.62 | 0.048 |
| 8716 | HCFC1 | -0.38 | 0.006 | -0.30 | $4.6×10^{-4}$ |
| 8717 | LINC02321 | 1.42 | 0.006 | 2.22 | 0.003 |
| 8718 | ZC4H2 | -0.77 | 0.006 | -1.09 | $7.0×10^{-6}$ |
| 8719 | RPL21 | 0.31 | 0.006 | 0.23 | 0.011 |
| 8720 | ENSG00000280106.1 | -1.32 | 0.006 | -1.35 | 0.016 |
| 8721 | LMLN2 | 1.19 | 0.006 | 1.97 | 0.005 |
| 8722 | GPSM2 | -0.81 | 0.006 | -1.66 | $1.1×10^{-6}$ |
| 8723 | ENSG00000177738.5 | 0.43 | 0.006 | 0.62 | $2.1×10^{-5}$ |
| 8724 | CALM3 | 0.63 | 0.006 | 0.21 | 0.004 |
| 8725 | LINC01311 | 0.94 | 0.006 | 2.22 | $1.5×10^{-4}$ |
| 8726 | VPS37A | -0.35 | 0.006 | -0.16 | 0.175 |
| 8727 | LINC01894 | 0.99 | 0.006 | -0.04 | 0.874 |
| 8728 | CENPS | 0.37 | 0.006 | 0.07 | 0.557 |
| 8729 | LINC01231 | 1.56 | 0.006 | 1.26 | 0.169 |
| 8730 | ENSG00000260971.4 | -1.85 | 0.006 | -1.12 | 0.106 |
| 8731 | ENSG00000267159.2 | 1.54 | 0.006 | 1.97 | 0.007 |
| 8732 | YPEL4 | 0.75 | 0.006 | 0.36 | 0.219 |
| 8733 | ENSG00000289513.1 | 1.63 | 0.006 | 1.91 | 0.009 |
| 8734 | H2AC4 | 1.45 | 0.006 | 1.36 | 0.149 |
| 8735 | THEG | 1.57 | 0.006 | 0.99 | 0.053 |
| 8736 | HEXIM2 | 0.36 | 0.006 | 0.33 | 0.024 |
| 8737 | POLR2G | 0.25 | 0.006 | 0.01 | 0.927 |
| 8738 | LYPLA1 | -0.32 | 0.006 | -0.42 | $6.0×10^{-5}$ |
| 8739 | TMX3 | 0.35 | 0.006 | 0.20 | 0.004 |
| 8740 | RBMS2 | -1.20 | 0.006 | -0.68 | $1.1×10^{-5}$ |
| 8741 | CRTC1 | 0.46 | 0.006 | 0.15 | 0.156 |
| 8742 | DBF4B | -0.91 | 0.006 | -0.30 | 0.035 |
| 8743 | HMGB1 | 0.36 | 0.006 | 0.12 | 0.157 |
| 8744 | SLX4 | 0.47 | 0.006 | 0.14 | 0.231 |
| 8745 | STX1A | -0.47 | 0.006 | -0.61 | $2.2×10^{-5}$ |
| 8746 | ENSG00000280433.1 | -0.59 | 0.006 | -0.20 | 0.536 |
| 8747 | LCE2A | 0.68 | 0.006 | 1.02 | 0.002 |

| Rank | Gene identifier | Versus all log2FC | Versus all q value | Versus healthy log2FC | Versus healthy q value |
|---|---|---|---|---|---|
| 8748 | CYP19A1 | 0.79 | 0.006 | 0.55 | 0.027 |
| 8749 | ENSG00000270147.1 | 1.49 | 0.006 | 0.79 | 0.422 |
| 8750 | ITGB8 | -1.79 | 0.006 | -0.96 | $4.2×10^{-4}$ |
| 8751 | TEP1 | -0.54 | 0.006 | -0.42 | 0.004 |
| 8752 | SNORD89 | -1.66 | 0.006 | -0.15 | 0.886 |
| 8753 | LINC01615 | 0.61 | 0.006 | 0.16 | 0.099 |
| 8754 | ENSG00000255093.2 | 2.17 | 0.006 | 3.42 | $1.5×10^{-5}$ |
| 8755 | PLSCR1 | -2.23 | 0.006 | -0.78 | $1.9×10^{-4}$ |
| 8756 | OVCA2 | 0.31 | 0.006 | 0.31 | 0.02 |
| 8757 | THOC3 | 0.41 | 0.006 | 0.16 | 0.16 |
| 8758 | MBD3 | 0.29 | 0.006 | 0.14 | 0.214 |
| 8759 | SLC11A2 | -0.49 | 0.006 | -0.34 | 0.007 |
| 8760 | LINC01819 | 1.45 | 0.006 | 1.75 | 0.025 |
| 8761 | PRIMA1 | 1.82 | 0.006 | 0.97 | 0.268 |
| 8762 | NDUFAF3 | 0.20 | 0.006 | 0.14 | 0.08 |
| 8763 | SQOR | -1.15 | 0.006 | -0.65 | $3.1×10^{-5}$ |
| 8764 | GMPPB | 0.41 | 0.006 | 0.23 | 0.105 |
| 8765 | PPCS | 0.50 | 0.006 | 0.37 | 0.001 |
| 8766 | LSM14B | -0.28 | 0.006 | -0.35 | $3.5×10^{-4}$ |
| 8767 | MFSD2A | 1.23 | 0.006 | 2.42 | $2.2×10^{-4}$ |
| 8768 | HS3ST6 | -2.34 | 0.006 | -3.13 | $4.6×10^{-4}$ |
| 8769 | ENSG00000274849.1 | -0.83 | 0.006 | -0.51 | 0.226 |
| 8770 | ENSG00000289042.1 | -1.54 | 0.006 | -0.25 | 0.782 |
| 8771 | RASSF1 | 0.44 | 0.006 | 0.70 | $3.5×10^{-4}$ |
| 8772 | WASHC5 | -0.51 | 0.006 | -0.92 | $5.5×10^{-6}$ |
| 8773 | SMIM1 | -2.06 | 0.006 | -1.62 | 0.013 |
| 8774 | RBP1 | 1.32 | 0.006 | 1.34 | 0.045 |
| 8775 | ENSG00000286765.1 | 1.54 | 0.006 | 1.34 | 0.078 |
| 8776 | PPP2CA | -0.50 | 0.006 | -0.34 | $1.5×10^{-4}$ |
| 8777 | THBS2 | -0.43 | 0.006 | -0.45 | 0.004 |
| 8778 | MTMR9LP | -0.62 | 0.006 | -0.73 | 0.002 |
| 8779 | ENSG00000256083.1 | 2.31 | 0.006 | 4.36 | $4.7×10^{-6}$ |
| 8780 | MAMDC2 | 0.68 | 0.006 | 0.12 | 0.359 |
| 8781 | ENSG00000272375.1 | 1.11 | 0.006 | 1.17 | 0.042 |
| 8782 | ZNF37BP | -0.64 | 0.006 | -0.76 | 0.003 |
| 8783 | ENSG00000249803.6 | 0.99 | 0.006 | 0.54 | 0.299 |
| 8784 | PTPRD | -1.02 | 0.006 | -0.43 | 0.048 |
| 8785 | ENSG00000261327.5 | 0.88 | 0.006 | 0.68 | 0.004 |
| 8786 | ZCCHC2 | -1.13 | 0.006 | -0.25 | 0.17 |
| 8787 | ALG9 | -0.39 | 0.006 | -0.45 | 0.003 |
| 8788 | GLUL | -0.63 | 0.006 | -0.91 | $3.9×10^{-5}$ |
| 8789 | NPIPB15 | -0.45 | 0.006 | -0.13 | 0.567 |
| 8790 | ENSG00000233017.3 | 1.97 | 0.006 | 2.74 | 0.002 |
| 8791 | DSTNP3 | 1.38 | 0.006 | 0.83 | 0.313 |
| 8792 | SET | 0.29 | 0.006 | 0.21 | 0.008 |
| 8793 | SLC39A6 | 0.46 | 0.006 | 0.46 | $3.1×10^{-5}$ |
| 8794 | ENSG00000278948.1 | 0.51 | 0.006 | 0.46 | 0.022 |
| 8795 | UCK1 | 0.47 | 0.006 | 0.27 | 0.038 |
| 8796 | CDH20 | -1.77 | 0.006 | -3.06 | $5.9×10^{-4}$ |
| 8797 | KTI12 | -0.31 | 0.006 | -0.10 | 0.324 |

| Rank | Gene identifier | Versus all log2FC | Versus all q value | Versus healthy log2FC | Versus healthy q value |
| --- | --- | --- | --- | --- | --- |
| 8798 | PSENEN | 0.27 | 0.006 | 0.26 | 0.021 |
| 8799 | ENSG00000289582.1 | -2.00 | 0.006 | -0.38 | 0.549 |
| 8800 | TMTC4 | -0.59 | 0.006 | -0.77 | $3.2×10^{-4}$ |
| 8801 | TPTEP2-CSNK1E | 2.07 | 0.006 | 3.72 | 0.003 |
| 8802 | WIZ | 0.26 | 0.006 | 0.11 | 0.086 |
| 8803 | RHOH | 1.67 | 0.006 | 2.81 | 0.002 |
| 8804 | LEP | 1.10 | 0.006 | 1.49 | 0.01 |
| 8805 | ZNF396 | 0.85 | 0.006 | 0.48 | 0.03 |
| 8806 | TBL1X | -0.62 | 0.006 | -0.96 | $4.4×10^{-6}$ |
| 8807 | NAAA | 0.50 | 0.006 | 0.15 | 0.073 |
| 8808 | MVP | -0.45 | 0.006 | -0.70 | $1.7×10^{-6}$ |
| 8809 | FSTL4 | 1.84 | 0.006 | 1.92 | 0.018 |
| 8810 | EBP | 0.60 | 0.006 | -0.08 | 0.643 |
| 8811 | SGMS1 | -0.34 | 0.006 | -0.32 | 0.003 |
| 8812 | WDR81 | -0.37 | 0.006 | -0.13 | 0.138 |
| 8813 | TTLL4 | -0.50 | 0.006 | -0.24 | 0.108 |
| 8814 | DAD1 | 0.34 | 0.006 | 0.03 | 0.758 |
| 8815 | COLQ | -0.76 | 0.006 | 0.00 | 0.997 |
| 8816 | C12ORF29 | 0.52 | 0.006 | 0.61 | $5.4×10^{-6}$ |
| 8817 | AGO3 | -0.30 | 0.006 | -0.33 | 0.035 |
| 8818 | HJURP | -0.74 | 0.006 | -1.28 | $5.5×10^{-6}$ |
| 8819 | RTEL1-TNFRSF6B | 0.48 | 0.006 | 0.63 | 0.005 |
| 8820 | MED27 | -0.50 | 0.006 | -0.28 | 0.017 |
| 8821 | OSTC | 0.31 | 0.006 | 0.05 | 0.668 |
| 8822 | CYP39A1 | -1.12 | 0.006 | -1.78 | $1.3×10^{-4}$ |
| 8823 | ENSG00000265967.1 | -1.35 | 0.006 | -0.97 | 0.184 |
| 8824 | ATAT1 | 0.36 | 0.006 | 0.25 | 0.045 |
| 8825 | SYNPO | 0.63 | 0.006 | 0.84 | $1.9×10^{-6}$ |
| 8826 | NOP14 | -0.32 | 0.006 | -0.32 | $4.8×10^{-4}$ |
| 8827 | PAPLN | 0.55 | 0.006 | 0.26 | 0.093 |
| 8828 | GCN1 | -0.28 | 0.006 | -0.52 | $3.0×10^{-6}$ |
| 8829 | PSMD12 | -0.40 | 0.006 | -0.22 | 0.007 |
| 8830 | ENSG00000279748.1 | 1.17 | 0.006 | 1.76 | 0.072 |
| 8831 | SPATA13 | -1.22 | 0.006 | -0.61 | $9.3×10^{-4}$ |
| 8832 | FBXO48 | 0.50 | 0.006 | 0.62 | 0.006 |
| 8833 | WHSC1L2P | 1.61 | 0.006 | 2.09 | 0.022 |
| 8834 | VWA8 | -0.45 | 0.006 | -0.68 | $7.8×10^{-5}$ |
| 8835 | CCDC59 | 0.62 | 0.006 | 0.92 | $2.3×10^{-6}$ |
| 8836 | ENSG00000256312.1 | 1.62 | 0.006 | 1.39 | 0.075 |
| 8837 | ENSG00000286236.1 | 1.67 | 0.006 | 1.08 | 0.349 |
| 8838 | ENSG00000279255.1 | 1.44 | 0.006 | 0.41 | 0.559 |
| 8839 | SLC45A1 | 0.89 | 0.006 | -0.01 | 0.969 |
| 8840 | ENSG00000260693.1 | 0.67 | 0.006 | 0.22 | 0.45 |
| 8841 | CEP72 | -0.65 | 0.006 | -0.89 | $8.5×10^{-4}$ |
| 8842 | ENSG00000289326.1 | 1.62 | 0.006 | 1.09 | 0.2 |
| 8843 | RDH10 | 0.36 | 0.006 | 0.50 | $5.0×10^{-4}$ |
| 8844 | GATAD2A | -0.31 | 0.006 | -0.30 | 0.002 |
| 8845 | STAC3 | -1.69 | 0.006 | -0.95 | 0.009 |
| 8846 | CHUK | -0.24 | 0.006 | -0.26 | 0.056 |
| 8847 | ADHFE1 | 0.44 | 0.006 | 0.47 | 0.011 |

| Rank | Gene identifier | Versus all log2FC | Versus all q value | Versus healthy log2FC | Versus healthy q value |
| --- | --- | --- | --- | --- | --- |
| 8848 | ENSG00000272622.2 | -0.74 | 0.006 | -0.78 | 0.013 |
| 8849 | KIF3B | -0.26 | 0.006 | -0.42 | $2.1×10^{-4}$ |
| 8850 | DIRAS2 | 1.86 | 0.006 | 2.14 | 0.021 |
| 8851 | ENSG00000283696.1 | 1.14 | 0.006 | 0.90 | 0.067 |
| 8852 | AUTS2 | -0.76 | 0.006 | -0.58 | $2.6×10^{-4}$ |
| 8853 | TAL2 | 1.24 | 0.006 | 1.60 | 0.023 |
| 8854 | RPLP0 | 0.66 | 0.006 | 0.12 | 0.201 |
| 8855 | ANKRD13B | 0.60 | 0.006 | 0.25 | 0.01 |
| 8856 | ENSG00000260926.3 | 1.73 | 0.006 | 1.99 | 0.01 |
| 8857 | SUN2 | 0.32 | 0.006 | 0.07 | 0.389 |
| 8858 | FAAP24 | 0.65 | 0.006 | 0.30 | 0.088 |
| 8859 | LINC02126 | 1.79 | 0.006 | 2.22 | 0.024 |
| 8860 | ENSG00000276571.1 | 1.38 | 0.006 | 1.93 | 0.011 |
| 8861 | RIPK2-DT | -1.09 | 0.006 | -0.31 | 0.13 |
| 8862 | DSN1 | 0.44 | 0.006 | 0.04 | 0.766 |
| 8863 | MELTF | 0.51 | 0.007 | 0.55 | 0.002 |
| 8864 | MRS2 | 0.38 | 0.007 | 0.30 | 0.002 |
| 8865 | ENSG00000253633.2 | 1.58 | 0.007 | 2.09 | 0.02 |
| 8866 | ENSG00000236643.1 | 1.60 | 0.007 | 1.80 | 0.047 |
| 8867 | MCF2L2 | -1.56 | 0.007 | -0.94 | 0.145 |
| 8868 | SPATA18 | 0.74 | 0.007 | -0.05 | 0.715 |
| 8869 | MIR378D2HG | 1.76 | 0.007 | 2.51 | 0.001 |
| 8870 | TRANK1 | -1.75 | 0.007 | -0.75 | $2.5×10^{-4}$ |
| 8871 | CHCHD1 | 0.35 | 0.007 | 0.23 | 0.063 |
| 8872 | ASB7 | -0.27 | 0.007 | -0.17 | 0.098 |
| 8873 | SYNJ2BP | -0.47 | 0.007 | -0.64 | 0.001 |
| 8874 | PSMC2P1 | -0.79 | 0.007 | -0.70 | 0.155 |
| 8875 | RBL1 | -0.74 | 0.007 | -1.35 | $4.9×10^{-6}$ |
| 8876 | KATNA1 | -0.31 | 0.007 | -0.56 | $4.8×10^{-5}$ |
| 8877 | DCLRE1A | 0.61 | 0.007 | -0.02 | 0.877 |
| 8878 | FAM90A12P | 1.62 | 0.007 | 1.75 | 0.099 |
| 8879 | UBAC1 | 0.38 | 0.007 | 0.06 | 0.536 |
| 8880 | PPA1 | -0.82 | 0.007 | -0.52 | $9.0×10^{-5}$ |
| 8881 | TOB2P1 | 0.70 | 0.007 | 1.43 | 0.001 |
| 8882 | RHPN1 | 1.06 | 0.007 | 1.12 | 0.004 |
| 8883 | PIGY-DT | 1.50 | 0.007 | 2.55 | 0.001 |
| 8884 | ALDH1L2 | -0.52 | 0.007 | -0.77 | $1.4×10^{-4}$ |
| 8885 | DET1 | -0.34 | 0.007 | -0.39 | 0.04 |
| 8886 | KCTD18 | 0.47 | 0.007 | -0.03 | 0.703 |
| 8887 | LAT | 0.65 | 0.007 | 1.26 | 0.013 |
| 8888 | LNX2 | 0.47 | 0.007 | 0.26 | 0.028 |
| 8889 | ENSG00000286585.2 | 1.34 | 0.007 | 0.88 | 0.077 |
| 8890 | CCNT2-AS1 | -0.77 | 0.007 | -0.46 | 0.13 |
| 8891 | TAF8 | -0.65 | 0.007 | -0.18 | 0.139 |
| 8892 | ROBO2 | -1.52 | 0.007 | -2.80 | $1.3×10^{-6}$ |
| 8893 | ENSG00000228384.4 | 1.03 | 0.007 | 1.31 | 0.053 |
| 8894 | ENSG00000288700.2 | -2.06 | 0.007 | -1.27 | 0.246 |
| 8895 | RPS3A | 0.49 | 0.007 | 0.10 | 0.33 |
| 8896 | FTLP12 | 1.55 | 0.007 | 2.19 | 0.007 |
| 8897 | ENSG00000274874.2 | -1.62 | 0.007 | -2.54 | 0.005 |

| Rank | Gene identifier | Versus all log2FC | Versus all q value | Versus healthy log2FC | Versus healthy q value |
| --- | --- | --- | --- | --- | --- |
| 8898 | RCN1P2 | 0.40 | 0.007 | 0.36 | 0.018 |
| 8899 | BLOC1S1 | 0.22 | 0.007 | 0.31 | 0.002 |
| 8900 | C1ORF21 | -0.76 | 0.007 | -0.86 | 0.001 |
| 8901 | AARSD1P1 | -1.53 | 0.007 | -1.03 | 0.259 |
| 8902 | CRYZL1 | -0.51 | 0.007 | -0.76 | $4.7×10^{-5}$ |
| 8903 | BEST2 | 1.61 | 0.007 | 1.56 | 0.127 |
| 8904 | ENSG00000215237.6 | 1.37 | 0.007 | 2.58 | $3.8×10^{-4}$ |
| 8905 | RNF217-AS1 | -1.15 | 0.007 | -0.48 | 0.476 |
| 8906 | BCL7C | 0.44 | 0.007 | -0.03 | 0.806 |
| 8907 | MT2A | -1.12 | 0.007 | -0.12 | 0.589 |
| 8908 | ZNF844 | -0.64 | 0.007 | -0.26 | 0.087 |
| 8909 | TNKS1BP1 | -0.45 | 0.007 | -0.57 | $1.8×10^{-5}$ |
| 8910 | TMEM167A | 0.20 | 0.007 | 0.07 | 0.34 |
| 8911 | FAM149A | 0.63 | 0.007 | 0.01 | 0.988 |
| 8912 | SLC19A3 | 1.32 | 0.007 | 2.80 | $6.2×10^{-4}$ |
| 8913 | KIF16B | -0.60 | 0.007 | -1.01 | $7.0×10^{-5}$ |
| 8914 | FANCL | -0.78 | 0.007 | -0.78 | $2.0×10^{-4}$ |
| 8915 | CDC23 | -0.26 | 0.007 | -0.38 | $3.9×10^{-4}$ |
| 8916 | ASTL | 1.09 | 0.007 | 1.38 | 0.045 |
| 8917 | ENSG00000270781.1 | 1.47 | 0.007 | 1.78 | 0.011 |
| 8918 | ENSG00000288725.1 | 2.52 | 0.007 | 3.52 | 0.018 |
| 8919 | PLAC9P1 | 0.90 | 0.007 | 0.63 | 0.021 |
| 8920 | PRKCG | 1.46 | 0.007 | 1.28 | 0.125 |
| 8921 | ATP10D | -0.46 | 0.007 | -0.18 | 0.211 |
| 8922 | TTC5 | 0.28 | 0.007 | 0.17 | 0.154 |
| 8923 | ENSG00000250961.2 | 1.28 | 0.007 | 0.15 | 0.681 |
| 8924 | ATP6AP1 | 0.35 | 0.007 | 0.29 | 0.001 |
| 8925 | ENSG00000286818.2 | 1.46 | 0.007 | 3.82 | $2.4×10^{-6}$ |
| 8926 | TTYH2 | 0.85 | 0.007 | 0.99 | $9.0×10^{-4}$ |
| 8927 | ENSG00000230695.2 | 1.50 | 0.007 | 2.49 | 0.001 |
| 8928 | RPL32P2 | 1.50 | 0.007 | 2.34 | $4.9×10^{-4}$ |
| 8929 | GPR161 | -0.61 | 0.007 | -0.34 | 0.012 |
| 8930 | TIAM1 | -0.63 | 0.007 | -0.72 | 0.008 |
| 8931 | PSMD14 | -0.30 | 0.007 | -0.29 | $7.4×10^{-4}$ |
| 8932 | PLEKHM1P1 | -0.39 | 0.007 | 0.05 | 0.777 |
| 8933 | PNPLA8 | -0.78 | 0.007 | -0.33 | 0.017 |
| 8934 | SLC6A7 | 1.99 | 0.007 | 2.18 | 0.019 |
| 8935 | FCF1P1 | 1.30 | 0.007 | 1.71 | 0.042 |
| 8936 | TOMM70 | -0.23 | 0.007 | -0.28 | 0.003 |
| 8937 | ENSG00000272426.1 | 1.51 | 0.007 | 1.26 | 0.168 |
| 8938 | CTPS1 | 0.41 | 0.007 | 0.38 | 0.006 |
| 8939 | LINC02361 | 0.91 | 0.007 | 0.28 | 0.293 |
| 8940 | AURKB | -0.66 | 0.007 | -1.18 | $2.5×10^{-5}$ |
| 8941 | FAM171B | 0.40 | 0.007 | 0.05 | 0.748 |
| 8942 | C9ORF135 | 1.80 | 0.007 | 2.94 | $3.6×10^{-4}$ |
| 8943 | AMZ1 | -1.29 | 0.007 | -1.80 | $1.2×10^{-4}$ |
| 8944 | ENSG00000250286.2 | 1.49 | 0.007 | 1.50 | 0.058 |
| 8945 | APCDD1L-DT | -1.45 | 0.007 | -0.83 | 0.002 |
| 8946 | ENSG00000231827.4 | 1.59 | 0.007 | 2.26 | 0.001 |
| 8947 | TRIM16L | -0.80 | 0.007 | -1.27 | $5.2×10^{-7}$ |

| Rank | Gene identifier | Versus all log2FC | Versus all q value | Versus healthy log2FC | Versus healthy q value |
| --- | --- | --- | --- | --- | --- |
| 8948 | FRMD6-AS1 | 0.62 | 0.007 | 0.81 | 0.016 |
| 8949 | TNS1 | -0.74 | 0.007 | -0.84 | $6.9×10^{-5}$ |
| 8950 | SLX9 | -0.44 | 0.007 | -0.07 | 0.718 |
| 8951 | CHCHD2 | 0.35 | 0.007 | 0.31 | 0.016 |
| 8952 | RN7SL834P | -1.96 | 0.007 | 0.94 | 0.183 |
| 8953 | ENSG00000287100.2 | -0.97 | 0.007 | -1.27 | 0.002 |
| 8954 | ENSG00000278922.1 | 1.50 | 0.007 | 2.49 | $2.2×10^{-4}$ |
| 8955 | ENSG00000273763.3 | 0.93 | 0.007 | 1.50 | 0.001 |
| 8956 | ENSG00000225092.2 | 1.48 | 0.007 | 1.87 | 0.02 |
| 8957 | ERBB3 | 0.82 | 0.007 | 0.62 | 0.067 |
| 8958 | DDOST | 0.30 | 0.007 | 0.28 | $2.0×10^{-4}$ |
| 8959 | ENSG00000272009.1 | 1.02 | 0.007 | 2.00 | 0.001 |
| 8960 | LINC01755 | 1.63 | 0.007 | 1.65 | 0.083 |
| 8961 | CD14 | 0.36 | 0.007 | 0.33 | 0.042 |
| 8962 | CHEK1 | -0.45 | 0.007 | -0.72 | $2.9×10^{-5}$ |
| 8963 | AIDA | -0.70 | 0.007 | -0.47 | $7.7×10^{-6}$ |
| 8964 | ENSG00000279822.1 | -1.05 | 0.007 | -1.38 | 0.01 |
| 8965 | ENSG00000273451.1 | 1.48 | 0.007 | 2.07 | 0.007 |
| 8966 | CPNE8-AS1 | 1.31 | 0.007 | 1.38 | 0.055 |
| 8967 | TRIM16 | -0.58 | 0.007 | -0.94 | $1.6×10^{-7}$ |
| 8968 | TSTD1 | 1.42 | 0.007 | 2.26 | 0.002 |
| 8969 | PIFO | 1.16 | 0.007 | 0.21 | 0.621 |
| 8970 | ENSG00000289330.1 | 1.41 | 0.007 | 1.66 | 0.028 |
| 8971 | ENSG00000234080.3 | 1.29 | 0.007 | 1.71 | 0.013 |
| 8972 | ENSG00000262119.1 | 1.42 | 0.007 | 1.22 | 0.131 |
| 8973 | SERPINA1 | -1.96 | 0.007 | -1.20 | 0.162 |
| 8974 | ENSG00000224536.2 | 1.12 | 0.007 | 0.40 | 0.408 |
| 8975 | LINC01136 | 1.48 | 0.007 | 1.67 | 0.012 |
| 8976 | LINC00589 | 1.14 | 0.007 | 0.41 | 0.407 |
| 8977 | MPZL3 | 1.23 | 0.007 | 1.39 | 0.1 |
| 8978 | LUC7L | -0.33 | 0.007 | -0.12 | 0.217 |
| 8979 | GABBR2 | 0.96 | 0.007 | 0.64 | 0.046 |
| 8980 | PIGN | -0.43 | 0.007 | -0.70 | $6.8×10^{-5}$ |
| 8981 | SEC23A | -0.40 | 0.007 | -0.76 | $2.2×10^{-6}$ |
| 8982 | VWC2 | -2.59 | 0.007 | -2.34 | 0.007 |
| 8983 | NAMPT | -1.44 | 0.007 | 0.04 | 0.848 |
| 8984 | VAV3 | -1.15 | 0.007 | -1.05 | 0.043 |
| 8985 | CD63 | 0.22 | 0.007 | 0.31 | $6.7×10^{-4}$ |
| 8986 | ZBTB7B | 0.55 | 0.007 | 0.60 | $8.0×10^{-6}$ |
| 8987 | ENSG00000260160.1 | -1.11 | 0.007 | -0.30 | 0.685 |
| 8988 | MAK16 | 0.55 | 0.007 | 1.03 | $9.1×10^{-6}$ |
| 8989 | ZNF337 | 0.49 | 0.007 | 0.33 | 0.004 |
| 8990 | ENSG00000255479.1 | 1.50 | 0.007 | 2.50 | 0.003 |
| 8991 | ENSG00000288044.2 | 0.52 | 0.007 | 0.90 | 0.003 |
| 8992 | BLNK | 1.96 | 0.007 | 2.66 | 0.032 |
| 8993 | NDUFB1 | 0.29 | 0.007 | 0.47 | 0.002 |
| 8994 | TOX | -1.63 | 0.007 | -2.51 | $1.1×10^{-4}$ |
| 8995 | CDK2AP1 | 0.37 | 0.007 | -0.01 | 0.919 |
| 8996 | ENSG00000286264.2 | 0.45 | 0.007 | 0.25 | 0.076 |
| 8997 | TMEM86B | -0.47 | 0.007 | -0.45 | 0.111 |

| Rank | Gene identifier | Versus all log2FC | Versus all q value | Versus healthy log2FC | Versus healthy q value |
| --- | --- | --- | --- | --- | --- |
| 8998 | SLC37A2 | 0.75 | 0.007 | 1.03 | $4.8×10^{-4}$ |
| 8999 | ZCWPW2 | -0.83 | 0.007 | -1.00 | 0.001 |
| 9000 | ENSG00000288208.1 | 2.05 | 0.007 | 2.62 | 0.026 |
| 9001 | ZNF326 | -0.41 | 0.007 | -0.44 | $4.1×10^{-4}$ |
| 9002 | ENSG00000274092.1 | 1.51 | 0.007 | 2.69 | $6.4×10^{-4}$ |
| 9003 | ENSG00000266088.6 | 1.36 | 0.007 | 1.34 | 0.05 |
| 9004 | IL13RA2 | 0.80 | 0.007 | 0.84 | 0.028 |
| 9005 | RPH3AL | -0.69 | 0.007 | -0.47 | 0.027 |
| 9006 | ENSG00000286001.1 | 1.14 | 0.007 | 1.75 | 0.002 |
| 9007 | ENSG00000273448.1 | 1.13 | 0.007 | 0.35 | 0.549 |
| 9008 | RNASEL | 0.58 | 0.007 | 0.42 | 0.008 |
| 9009 | TTC9C | -0.41 | 0.007 | -0.18 | 0.045 |
| 9010 | NIT1 | 0.24 | 0.007 | 0.11 | 0.169 |
| 9011 | C15ORF65 | 0.64 | 0.007 | 0.18 | 0.515 |
| 9012 | ENSG00000287837.1 | 0.85 | 0.007 | 0.68 | 0.059 |
| 9013 | EEF1DP7 | 1.57 | 0.007 | 2.00 | 0.013 |
| 9014 | ENSG00000285367.2 | -1.39 | 0.007 | -0.88 | 0.058 |
| 9015 | PHKA1-AS1 | -1.83 | 0.007 | -0.38 | 0.535 |
| 9016 | PLS3 | -0.54 | 0.007 | -0.33 | $8.4×10^{-6}$ |
| 9017 | NIBAN2 | -0.61 | 0.007 | -0.65 | $8.3×10^{-8}$ |
| 9018 | FNDC4 | 0.59 | 0.007 | 0.56 | $6.7×10^{-5}$ |
| 9019 | ENSG00000286940.1 | 0.96 | 0.007 | 1.57 | $1.3×10^{-5}$ |
| 9020 | LIMA1 | -0.74 | 0.007 | -0.57 | $3.5×10^{-5}$ |
| 9021 | UBE2FP1 | -1.12 | 0.007 | -0.62 | 0.182 |
| 9022 | ENSG00000273428.4 | 1.58 | 0.007 | 2.23 | 0.008 |
| 9023 | SEPTIN9 | -0.55 | 0.007 | -0.99 | $2.1×10^{-7}$ |
| 9024 | LRRC2 | 0.71 | 0.007 | 0.27 | 0.024 |
| 9025 | ENSG00000273987.1 | 1.30 | 0.007 | 0.93 | 0.138 |
| 9026 | PIK3R2 | 0.60 | 0.007 | 0.03 | 0.665 |
| 9027 | SCARB1 | 0.44 | 0.007 | 0.20 | 0.008 |
| 9028 | TLCD4 | 0.56 | 0.007 | 0.18 | 0.504 |
| 9029 | LINC02115 | 1.01 | 0.007 | 1.17 | 0.134 |
| 9030 | OR10AB1P | -3.11 | 0.007 | -1.40 | 0.112 |
| 9031 | NPIPB12 | -0.69 | 0.007 | 0.14 | 0.578 |
| 9032 | HNRNPA3P6 | -1.94 | 0.007 | -1.12 | 0.354 |
| 9033 | ENSG00000289241.1 | 1.72 | 0.007 | 2.19 | 0.003 |
| 9034 | ENSG00000218175.2 | 0.95 | 0.007 | 1.06 | 0.045 |
| 9035 | ENSG00000271828.1 | 1.42 | 0.007 | 2.16 | 0.01 |
| 9036 | KRT23 | 1.73 | 0.007 | 2.32 | 0.005 |
| 9037 | CALU | 0.61 | 0.007 | 0.08 | 0.154 |
| 9038 | ADAMTS6 | -1.25 | 0.008 | -0.26 | 0.053 |
| 9039 | FUT5 | 1.68 | 0.008 | 2.09 | 0.048 |
| 9040 | TMEM200C | 1.38 | 0.008 | 1.81 | 0.03 |
| 9041 | BBS9 | -0.69 | 0.008 | -1.20 | $3.5×10^{-6}$ |
| 9042 | ACOT12 | 1.61 | 0.008 | 1.46 | 0.119 |
| 9043 | EPCAM-DT | 1.54 | 0.008 | 1.53 | 0.046 |
| 9044 | CHKA | -0.66 | 0.008 | -0.54 | $1.1×10^{-4}$ |
| 9045 | OMP | 1.41 | 0.008 | 2.96 | $1.7×10^{-4}$ |
| 9046 | C1QBP | 0.33 | 0.008 | 0.29 | 0.026 |
| 9047 | LARS2-AS1 | 1.50 | 0.008 | 2.02 | 0.01 |

| Rank | Gene identifier | Versus all log2FC | Versus all q value | Versus healthy log2FC | Versus healthy q value |
| --- | --- | --- | --- | --- | --- |
| 9048 | ENSG00000274354.1 | 1.60 | 0.008 | 1.04 | 0.279 |
| 9049 | FEN1 | 0.55 | 0.008 | 0.01 | 0.981 |
| 9050 | ENSG00000283559.2 | 2.13 | 0.008 | 1.17 | 0.424 |
| 9051 | KDSR-DT | 0.84 | 0.008 | 1.74 | $2.2×10^{-5}$ |
| 9052 | NAMPTP1 | -1.53 | 0.008 | 0.01 | 0.958 |
| 9053 | CHST13 | 1.77 | 0.008 | 1.36 | 0.118 |
| 9054 | STK40 | -0.50 | 0.008 | -0.46 | $4.4×10^{-5}$ |
| 9055 | RNF123 | 0.21 | 0.008 | 0.11 | 0.128 |
| 9056 | LY6K | 0.57 | 0.008 | 0.83 | $3.2×10^{-6}$ |
| 9057 | VDAC1 | 0.14 | 0.008 | 0.10 | 0.119 |
| 9058 | ANKRD2 | 1.01 | 0.008 | 0.34 | 0.274 |
| 9059 | ENSG00000285641.1 | 0.61 | 0.008 | 1.12 | $4.7×10^{-6}$ |
| 9060 | ENSG00000261655.1 | 1.76 | 0.008 | -0.38 | 0.678 |
| 9061 | SLC12A6 | 0.32 | 0.008 | 0.19 | 0.052 |
| 9062 | MORN1 | 0.51 | 0.008 | 0.37 | 0.028 |
| 9063 | MED14OS | 0.88 | 0.008 | 0.80 | 0.08 |
| 9064 | GALNT1 | -0.28 | 0.008 | -0.39 | $1.3×10^{-4}$ |
| 9065 | ZNF471 | -0.42 | 0.008 | -0.58 | 0.001 |
| 9066 | ENSG00000289061.1 | 1.44 | 0.008 | 2.09 | 0.012 |
| 9067 | ITPR1-DT | 1.46 | 0.008 | 0.99 | 0.218 |
| 9068 | ENSG00000225720.7 | 1.11 | 0.008 | 1.28 | 0.13 |
| 9069 | CFDP1 | -0.36 | 0.008 | -0.56 | $3.5×10^{-6}$ |
| 9070 | ENSG00000141979.4 | 1.24 | 0.008 | 1.43 | 0.158 |
| 9071 | MKI67 | -0.81 | 0.008 | -1.48 | $2.0×10^{-6}$ |
| 9072 | METTL14 | -0.29 | 0.008 | -0.10 | 0.366 |
| 9073 | MT-TQ | 1.51 | 0.008 | 1.84 | 0.015 |
| 9074 | MTND5P11 | 0.85 | 0.008 | 1.11 | 0.043 |
| 9075 | OR2C3 | 1.35 | 0.008 | 1.40 | 0.077 |
| 9076 | ENSG00000236166.1 | -1.21 | 0.008 | -1.56 | 0.009 |
| 9077 | FAM86KP | 1.39 | 0.008 | 1.92 | 0.01 |
| 9078 | DNAAF9 | -0.41 | 0.008 | -0.53 | 0.004 |
| 9079 | SP4 | -0.70 | 0.008 | -0.36 | 0.139 |
| 9080 | SEMA3D | -1.96 | 0.008 | -1.50 | $1.7×10^{-5}$ |
| 9081 | ENSG00000269921.1 | 1.45 | 0.008 | 1.61 | 0.054 |
| 9082 | ZNF222 | 0.58 | 0.008 | 1.10 | $1.2×10^{-5}$ |
| 9083 | ENSG00000257622.1 | 1.54 | 0.008 | 2.04 | 0.043 |
| 9084 | TXN | 0.24 | 0.008 | 0.22 | 0.021 |
| 9085 | ENSG00000288754.1 | 1.30 | 0.008 | 1.14 | 0.176 |
| 9086 | KCTD17 | 0.43 | 0.008 | 0.30 | 0.005 |
| 9087 | LINC01730 | 0.86 | 0.008 | 2.05 | 0.008 |
| 9088 | FRG1HP | -0.40 | 0.008 | -0.45 | $4.8×10^{-4}$ |
| 9089 | PSTK | 0.43 | 0.008 | 0.32 | 0.13 |
| 9090 | PSMC1 | -0.21 | 0.008 | -0.12 | 0.146 |
| 9091 | COL1A1 | -1.02 | 0.008 | -1.66 | $5.3×10^{-6}$ |
| 9092 | CCT6P3 | -0.55 | 0.008 | -0.25 | 0.358 |
| 9093 | UBE2H | -0.38 | 0.008 | -0.50 | 0.001 |
| 9094 | BBS12 | 0.39 | 0.008 | 0.71 | $3.1×10^{-6}$ |
| 9095 | WNT9A | 0.67 | 0.008 | 0.41 | 0.003 |
| 9096 | SAP30BP | -0.36 | 0.008 | -0.08 | 0.299 |
| 9097 | PTRH1 | 0.35 | 0.008 | 0.13 | 0.406 |

| Rank | Gene identifier | Versus all log2FC | Versus all q value | Versus healthy log2FC | Versus healthy q value |
| --- | --- | --- | --- | --- | --- |
| 9098 | RPAIN | 0.30 | 0.008 | 0.26 | 0.031 |
| 9099 | ENSG00000270210.1 | 1.47 | 0.008 | 2.32 | 0.004 |
| 9100 | ALOX12B | 1.60 | 0.008 | 1.77 | 0.011 |
| 9101 | DNAH10OS | 1.00 | 0.008 | 0.28 | 0.116 |
| 9102 | ENSG00000272411.1 | 1.53 | 0.008 | 2.11 | 0.016 |
| 9103 | ATF3 | 1.91 | 0.008 | 3.88 | $5.2×10^{-7}$ |
| 9104 | TGM4 | 1.87 | 0.008 | 2.88 | $2.9×10^{-4}$ |
| 9105 | GHDC | 0.59 | 0.008 | 0.29 | 0.005 |
| 9106 | ABCA6 | -0.84 | 0.008 | -0.86 | $4.5×10^{-4}$ |
| 9107 | FAM111A-DT | 0.70 | 0.008 | 0.78 | $8.6×10^{-4}$ |
| 9108 | SSXP10 | 1.27 | 0.008 | 1.83 | 0.006 |
| 9109 | LY6E-DT | -0.84 | 0.008 | -0.65 | 0.001 |
| 9110 | PSMC3 | 0.16 | 0.008 | 0.08 | 0.425 |
| 9111 | RNPEP | 0.35 | 0.008 | 0.19 | 0.015 |
| 9112 | AQP4-AS1 | 1.46 | 0.008 | 2.51 | 0.002 |
| 9113 | TAGLN | 0.85 | 0.008 | 0.95 | 0.031 |
| 9114 | ENSG00000236427.1 | 1.33 | 0.008 | 1.82 | 0.016 |
| 9115 | HERC2P7 | 1.69 | 0.008 | 2.47 | 0.008 |
| 9116 | ENSG00000240758.2 | 1.89 | 0.008 | 2.25 | 0.053 |
| 9117 | HADH | 0.62 | 0.008 | -0.01 | 0.929 |
| 9118 | PHLDB1 | -0.51 | 0.008 | -0.48 | 0.002 |
| 9119 | ENSG00000217275.2 | 1.49 | 0.008 | 1.24 | 0.04 |
| 9120 | ENSG00000267131.1 | -1.48 | 0.008 | -1.52 | 0.068 |
| 9121 | CEP164 | -0.37 | 0.008 | -0.28 | 0.005 |
| 9122 | ENSG00000289294.1 | 0.40 | 0.008 | 0.19 | 0.346 |
| 9123 | SERPINA3 | 1.70 | 0.008 | 2.02 | 0.049 |
| 9124 | FOXP3 | 1.34 | 0.008 | 1.15 | 0.118 |
| 9125 | ATG4C | -0.49 | 0.008 | -0.83 | $7.4×10^{-5}$ |
| 9126 | CTTN | -0.21 | 0.008 | -0.28 | $2.5×10^{-4}$ |
| 9127 | SLC20A2 | -0.36 | 0.008 | -0.51 | $7.1×10^{-5}$ |
| 9128 | THUMPD2 | -0.55 | 0.008 | -0.35 | 0.066 |
| 9129 | LINC02757 | 0.74 | 0.008 | 1.47 | $2.6×10^{-4}$ |
| 9130 | SYF2 | 0.28 | 0.008 | 0.43 | $1.5×10^{-4}$ |
| 9131 | LRRCC1 | -0.58 | 0.008 | -0.91 | $9.4×10^{-5}$ |
| 9132 | DPY19L1P1 | -1.33 | 0.008 | -0.92 | 0.224 |
| 9133 | ENSG00000289304.1 | 1.58 | 0.008 | 1.97 | 0.042 |
| 9134 | PAPOLB | 1.65 | 0.008 | 2.62 | 0.004 |
| 9135 | MCCC2 | 0.19 | 0.008 | 0.06 | 0.585 |
| 9136 | NAA25 | -0.39 | 0.008 | -0.31 | 0.03 |
| 9137 | ENSG00000267737.1 | 1.43 | 0.008 | 1.13 | 0.022 |
| 9138 | OTUD5 | -0.25 | 0.008 | -0.11 | 0.112 |
| 9139 | ENSG00000272977.1 | 0.56 | 0.008 | 0.68 | 0.014 |
| 9140 | ENSG00000253286.6 | 1.79 | 0.008 | 2.96 | $1.7×10^{-4}$ |
| 9141 | SMYD3 | -0.73 | 0.008 | -0.94 | $5.4×10^{-6}$ |
| 9142 | EHD2 | -0.71 | 0.008 | -1.18 | $1.2×10^{-6}$ |
| 9143 | ENSG00000286403.1 | -2.14 | 0.008 | 0.05 | 0.94 |
| 9144 | MACROH2A2 | -0.86 | 0.008 | -0.96 | $8.6×10^{-4}$ |
| 9145 | DYRK3 | 0.77 | 0.008 | 1.11 | $1.8×10^{-7}$ |
| 9146 | PLCB2 | 1.37 | 0.008 | 1.36 | 0.045 |
| 9147 | AIPL1 | -1.96 | 0.008 | -0.59 | 0.49 |

| Rank | Gene identifier | Versus all log2FC | Versus all q value | Versus healthy log2FC | Versus healthy q value |
| --- | --- | --- | --- | --- | --- |
| 9148 | ENSG00000255028.5 | -1.61 | 0.008 | -1.58 | 0.03 |
| 9149 | ENSG00000226445.2 | 0.47 | 0.008 | 0.69 | 0.009 |
| 9150 | RWDD3 | 0.43 | 0.008 | 0.12 | 0.354 |
| 9151 | ARL5C | 1.56 | 0.008 | 2.05 | 0.031 |
| 9152 | CBX5 | -0.49 | 0.008 | -0.92 | $1.0×10^{-5}$ |
| 9153 | TLR9 | 2.36 | 0.008 | 3.32 | 0.077 |
| 9154 | IGLV1-50 | 1.24 | 0.008 | 1.60 | 0.097 |
| 9155 | ENSG00000285646.2 | 1.71 | 0.008 | 3.31 | $1.2×10^{-5}$ |
| 9156 | GASK1B | 0.78 | 0.008 | 0.14 | 0.628 |
| 9157 | MN1 | -0.76 | 0.008 | -0.30 | 0.002 |
| 9158 | ENSG00000255872.3 | -3.17 | 0.008 | -3.31 | 0.018 |
| 9159 | ROR1-AS1 | 0.98 | 0.008 | 1.01 | 0.021 |
| 9160 | ENSG00000251602.7 | -0.95 | 0.008 | -1.68 | $8.8×10^{-7}$ |
| 9161 | MOSPD2 | -0.43 | 0.008 | -0.44 | 0.012 |
| 9162 | LPIN3 | 0.61 | 0.008 | 0.50 | $2.0×10^{-5}$ |
| 9163 | KCTD16 | -1.32 | 0.008 | -1.53 | 0.013 |
| 9164 | FAM86EP | 0.62 | 0.008 | 0.44 | 0.062 |
| 9165 | OSBPL7 | 0.82 | 0.008 | 0.39 | 0.005 |
| 9166 | ATF1 | -0.35 | 0.008 | -0.20 | 0.042 |
| 9167 | QRSL1 | -0.36 | 0.008 | -0.23 | 0.039 |
| 9168 | PPP1R3E | 0.54 | 0.008 | 0.13 | 0.413 |
| 9169 | GSTM4 | 0.61 | 0.008 | 0.10 | 0.28 |
| 9170 | TCEA1 | -0.57 | 0.008 | -0.39 | $4.3×10^{-6}$ |
| 9171 | ENSG00000275703.1 | 1.44 | 0.008 | -0.02 | 0.984 |
| 9172 | SYNM | 0.58 | 0.008 | 0.08 | 0.541 |
| 9173 | POLR1E | 0.46 | 0.008 | 0.04 | 0.694 |
| 9174 | DLGAP1 | -1.08 | 0.008 | -0.59 | 0.089 |
| 9175 | ENSG00000224014.1 | -1.40 | 0.008 | -0.48 | 0.564 |
| 9176 | ENSG00000256433.3 | -0.95 | 0.008 | -0.51 | 0.223 |
| 9177 | PLA2G2A | 1.50 | 0.008 | 1.83 | 0.027 |
| 9178 | ZNF230-DT | 0.72 | 0.008 | 0.54 | 0.18 |
| 9179 | FXYD2 | 1.57 | 0.008 | 2.00 | 0.017 |
| 9180 | UQCRFS1-DT | 1.42 | 0.008 | 1.42 | 0.102 |
| 9181 | NECAP1 | 0.39 | 0.008 | 0.81 | $2.2×10^{-7}$ |
| 9182 | SMYD5 | 0.32 | 0.008 | 0.28 | 0.02 |
| 9183 | ZNF883 | 0.71 | 0.008 | -0.19 | 0.243 |
| 9184 | PLAC4 | 1.19 | 0.008 | 1.22 | 0.113 |
| 9185 | C7ORF26 | -0.23 | 0.008 | -0.28 | 0.011 |
| 9186 | DGUOK-AS1 | 0.87 | 0.008 | 0.11 | 0.749 |
| 9187 | TMEM214 | 0.24 | 0.008 | 0.06 | 0.556 |
| 9188 | SGO1 | -0.58 | 0.008 | -0.91 | $1.4×10^{-4}$ |
| 9189 | PLGLB1 | -1.66 | 0.008 | -0.86 | 0.425 |
| 9190 | ATPAF2 | 0.25 | 0.009 | 0.03 | 0.836 |
| 9191 | MSL3P1 | 1.41 | 0.009 | 0.64 | 0.014 |
| 9192 | ENSG00000232732.11 | 1.36 | 0.009 | 2.79 | $6.5×10^{-4}$ |
| 9193 | ENSG00000264876.2 | 1.67 | 0.009 | -0.25 | 0.524 |
| 9194 | KLF13 | -0.50 | 0.009 | -0.73 | $2.9×10^{-6}$ |
| 9195 | GSTO1 | -0.42 | 0.009 | -0.20 | 0.031 |
| 9196 | CCL3 | -2.69 | 0.009 | -0.74 | 0.235 |
| 9197 | ENSG00000289004.1 | 1.55 | 0.009 | 2.58 | 0.004 |

| Rank | Gene identifier | Versus all log2FC | Versus all q value | Versus healthy log2FC | Versus healthy q value |
| --- | --- | --- | --- | --- | --- |
| 9198 | MEP1B | -4.33 | 0.009 | -0.61 | 0.365 |
| 9199 | ENSG00000198211.8 | 2.33 | 0.009 | 2.13 | 0.155 |
| 9200 | ENSG00000287985.1 | -1.47 | 0.009 | -1.82 | 0.012 |
| 9201 | KYNU | -1.43 | 0.009 | 0.05 | 0.874 |
| 9202 | SUSD4 | 1.59 | 0.009 | 2.85 | 0.001 |
| 9203 | CLDN12 | 0.50 | 0.009 | 0.78 | $2.5×10^{-6}$ |
| 9204 | CALCR | -1.10 | 0.009 | -0.91 | 0.118 |
| 9205 | PTPRJ | -0.68 | 0.009 | -0.44 | 0.001 |
| 9206 | ASB16 | -1.61 | 0.009 | -2.05 | 0.012 |
| 9207 | ENSG00000287339.1 | 1.28 | 0.009 | 1.26 | 0.207 |
| 9208 | GPAT2 | 0.38 | 0.009 | 0.12 | 0.377 |
| 9209 | ENSG00000282393.1 | 0.76 | 0.009 | 0.65 | $2.0×10^{-4}$ |
| 9210 | MAFB | 0.83 | 0.009 | 0.89 | 0.001 |
| 9211 | PRSS36 | 0.85 | 0.009 | 0.28 | 0.43 |
| 9212 | LINC02496 | 0.98 | 0.009 | 0.63 | 0.458 |
| 9213 | PKN3 | -0.63 | 0.009 | -1.04 | $4.0×10^{-6}$ |
| 9214 | CABIN1 | -0.54 | 0.009 | -0.76 | $9.7×10^{-7}$ |
| 9215 | ENSG00000258101.2 | 0.85 | 0.009 | 0.48 | 0.146 |
| 9216 | LINC02246 | -1.50 | 0.009 | -0.35 | 0.688 |
| 9217 | MCTP1 | -1.25 | 0.009 | -0.96 | 0.002 |
| 9218 | TACC3 | -0.54 | 0.009 | -0.97 | $1.8×10^{-6}$ |
| 9219 | RPL29P19 | 1.00 | 0.009 | 1.78 | $4.3×10^{-5}$ |
| 9220 | ZNF136 | -0.56 | 0.009 | -0.23 | 0.165 |
| 9221 | NUDT4B | -0.54 | 0.009 | -0.49 | 0.004 |
| 9222 | ENSG00000274363.1 | 1.56 | 0.009 | 2.16 | 0.015 |
| 9223 | VPS35 | -0.18 | 0.009 | -0.25 | $8.3×10^{-4}$ |
| 9224 | CDKN1C | 0.80 | 0.009 | 0.23 | 0.295 |
| 9225 | ENSG00000283491.1 | 1.30 | 0.009 | 1.24 | 0.141 |
| 9226 | ENSG00000272745.1 | 1.45 | 0.009 | 2.45 | 0.003 |
| 9227 | C1ORF131 | -0.45 | 0.009 | -0.10 | 0.487 |
| 9228 | ENSG00000287804.2 | 1.89 | 0.009 | 3.19 | $1.7×10^{-4}$ |
| 9229 | PGF | 1.24 | 0.009 | 2.03 | $5.4×10^{-7}$ |
| 9230 | ENSG00000279207.1 | 0.55 | 0.009 | 0.15 | 0.38 |
| 9231 | BAX | 0.41 | 0.009 | 0.35 | $2.3×10^{-4}$ |
| 9232 | LINC00520 | 1.26 | 0.009 | 2.51 | $6.2×10^{-4}$ |
| 9233 | NFU1 | -0.26 | 0.009 | -0.45 | $2.6×10^{-4}$ |
| 9234 | TEN1 | 0.27 | 0.009 | 0.15 | 0.238 |
| 9235 | ANO3 | -1.64 | 0.009 | -2.23 | $8.0×10^{-6}$ |
| 9236 | ENSG00000289599.1 | 1.53 | 0.009 | 2.15 | 0.002 |
| 9237 | GSTCD | -0.44 | 0.009 | -0.67 | $1.7×10^{-4}$ |
| 9238 | GOT2 | 0.25 | 0.009 | -0.01 | 0.874 |
| 9239 | ENSG00000262714.1 | 1.24 | 0.009 | 1.48 | 0.103 |
| 9240 | ZNF789 | 0.44 | 0.009 | 0.92 | $1.4×10^{-4}$ |
| 9241 | ENSG00000235545.1 | -1.18 | 0.009 | -0.99 | 0.12 |
| 9242 | ST3GAL1 | -1.03 | 0.009 | -0.09 | 0.421 |
| 9243 | DNMBP-AS1 | 1.94 | 0.009 | 3.01 | 0.001 |
| 9244 | ENSG00000279030.1 | -1.18 | 0.009 | -0.59 | 0.346 |
| 9245 | MEN1 | 0.33 | 0.009 | 0.22 | 0.021 |
| 9246 | ENSG00000289415.1 | 1.00 | 0.009 | 1.43 | 0.003 |
| 9247 | GRB14 | 0.84 | 0.009 | 1.08 | 0.004 |

| Rank | Gene identifier | Versus all log2FC | Versus all q value | Versus healthy log2FC | Versus healthy q value |
| --- | --- | --- | --- | --- | --- |
| 9248 | CBARP-DT | 1.30 | 0.009 | 1.12 | 0.116 |
| 9249 | BGLAP | 1.40 | 0.009 | 2.11 | 0.003 |
| 9250 | ADAMTSL5 | 0.38 | 0.009 | 0.31 | 0.005 |
| 9251 | TMEM242-DT | 1.46 | 0.009 | 1.80 | 0.021 |
| 9252 | ENSG00000276131.1 | 1.00 | 0.009 | 0.96 | 0.04 |
| 9253 | IDH3B | 0.36 | 0.009 | 0.24 | 0.015 |
| 9254 | MGLL | -0.37 | 0.009 | -0.19 | 0.007 |
| 9255 | CLSTN3 | -0.98 | 0.009 | -0.37 | 0.011 |
| 9256 | ENSG00000285713.1 | -1.48 | 0.009 | -1.08 | 0.13 |
| 9257 | MAFG-DT | -0.92 | 0.009 | -1.21 | $3.5×10^{-5}$ |
| 9258 | ENSG00000273394.1 | 1.29 | 0.009 | 1.32 | 0.077 |
| 9259 | BRD3 | -0.50 | 0.009 | -0.62 | $4.5×10^{-6}$ |
| 9260 | CA5A | 0.89 | 0.009 | 0.43 | 0.249 |
| 9261 | RNF6 | 0.45 | 0.009 | 0.51 | $3.9×10^{-6}$ |
| 9262 | RPL7 | 0.46 | 0.009 | 0.19 | 0.018 |
| 9263 | ENSG00000272762.5 | 1.61 | 0.009 | 2.30 | 0.004 |
| 9264 | ENSG00000273365.1 | 1.38 | 0.009 | 1.74 | 0.06 |
| 9265 | ADAM10 | -0.52 | 0.009 | -0.80 | $5.3×10^{-6}$ |
| 9266 | NOL3 | 0.56 | 0.009 | 0.31 | 0.011 |
| 9267 | TXK | -1.17 | 0.009 | -0.47 | 0.342 |
| 9268 | SMCO1 | 1.19 | 0.009 | 1.61 | 0.074 |
| 9269 | CTDSP1 | -0.44 | 0.009 | -0.75 | $4.3×10^{-7}$ |
| 9270 | FAM210A | -0.45 | 0.009 | -0.17 | 0.087 |
| 9271 | RPS23 | 0.29 | 0.009 | 0.21 | 0.014 |
| 9272 | ENSG00000253163.1 | 1.36 | 0.009 | 1.68 | 0.076 |
| 9273 | GRIPAP1 | -0.44 | 0.009 | -0.05 | 0.609 |
| 9274 | ENSG00000278743.1 | 1.48 | 0.009 | 2.15 | 0.006 |
| 9275 | KMT2E-AS1 | -0.55 | 0.009 | -0.11 | 0.75 |
| 9276 | ENSG00000287721.1 | 0.86 | 0.009 | 1.02 | 0.075 |
| 9277 | FILIP1L | -0.80 | 0.009 | -0.36 | 0.001 |
| 9278 | ATAD3C | 0.61 | 0.009 | 0.77 | 0.043 |
| 9279 | NFIA-AS2 | 1.51 | 0.009 | 2.42 | 0.002 |
| 9280 | HECW2 | -0.57 | 0.009 | -0.52 | $9.7×10^{-4}$ |
| 9281 | ENSG00000288772.1 | -1.43 | 0.009 | -0.19 | 0.849 |
| 9282 | IGHMBP2 | -0.29 | 0.009 | -0.06 | 0.6 |
| 9283 | NPFFR2 | 1.98 | 0.009 | 3.37 | $2.4×10^{-5}$ |
| 9284 | YBX1P2 | 1.02 | 0.009 | 0.58 | 0.279 |
| 9285 | ENSG00000248599.2 | 1.86 | 0.009 | 2.68 | 0.005 |
| 9286 | RPS15AP36 | 1.51 | 0.009 | 0.84 | 0.22 |
| 9287 | ACVR2A | -0.32 | 0.009 | -0.45 | 0.004 |
| 9288 | ENSG00000259744.1 | 1.46 | 0.009 | 2.48 | $9.1×10^{-4}$ |
| 9289 | KANK3 | 1.18 | 0.009 | 1.09 | 0.025 |
| 9290 | WASH4P | 1.59 | 0.009 | 2.28 | 0.012 |
| 9291 | CEBPB | -0.84 | 0.009 | -0.08 | 0.315 |
| 9292 | COX5B | 0.25 | 0.009 | 0.33 | 0.003 |
| 9293 | SUSD6 | 0.38 | 0.009 | 0.73 | $1.9×10^{-5}$ |
| 9294 | L3MBTL4 | -2.32 | 0.009 | -0.58 | 0.532 |
| 9295 | ENSG00000279349.1 | 1.57 | 0.009 | 1.53 | 0.115 |
| 9296 | HMGB3P7 | -1.55 | 0.009 | -2.13 | 0.005 |
| 9297 | ABHD8 | 0.65 | 0.009 | 0.38 | 0.004 |

| Rank | Gene identifier | Versus all log2FC | Versus all q value | Versus healthy log2FC | Versus healthy q value |
| --- | --- | --- | --- | --- | --- |
| 9298 | NOXO1 | 1.10 | 0.009 | 2.40 | 0.006 |
| 9299 | FBXW4P1 | -0.95 | 0.009 | -0.82 | 0.051 |
| 9300 | GTSF1L | 1.38 | 0.009 | 1.74 | 0.063 |
| 9301 | ZNF559 | -0.48 | 0.009 | -0.61 | $6.4×10^{-4}$ |
| 9302 | NEIL1 | 0.71 | 0.009 | 0.43 | 0.002 |
| 9303 | CHRNA10 | -0.99 | 0.009 | -0.57 | 0.315 |
| 9304 | AK3 | 0.44 | 0.009 | 0.31 | 0.001 |
| 9305 | COL10A1 | 0.38 | 0.009 | 0.30 | 0.064 |
| 9306 | FGFR4 | 1.04 | 0.009 | 1.48 | $4.4×10^{-5}$ |
| 9307 | ASAP2 | -0.46 | 0.009 | -0.82 | $1.5×10^{-6}$ |
| 9308 | ENSG00000289526.1 | 1.99 | 0.009 | 3.03 | $1.6×10^{-4}$ |
| 9309 | PANK1 | 0.68 | 0.009 | 0.28 | 0.012 |
| 9310 | CTF2P | 1.24 | 0.009 | 1.49 | 0.071 |
| 9311 | TMEM245 | 0.25 | 0.009 | 0.30 | 0.001 |
| 9312 | ZNF593OS | 1.42 | 0.009 | 1.80 | 0.023 |
| 9313 | ZNF302 | 0.44 | 0.009 | 0.53 | $3.4×10^{-5}$ |
| 9314 | SYNE3 | -0.91 | 0.009 | -1.50 | $1.2×10^{-6}$ |
| 9315 | ENSG00000286491.2 | 1.11 | 0.01 | 1.09 | 0.105 |
| 9316 | ENSG00000260895.1 | 1.39 | 0.01 | 1.53 | 0.098 |
| 9317 | HOPX | 1.44 | 0.01 | 1.19 | 0.176 |
| 9318 | PCMTD1 | -0.51 | 0.01 | -0.28 | 0.052 |
| 9319 | MED29 | 0.32 | 0.01 | 0.45 | $2.9×10^{-5}$ |
| 9320 | ENSG00000289021.1 | 0.60 | 0.01 | 0.78 | 0.023 |
| 9321 | HAS3 | 1.01 | 0.01 | 2.18 | $3.9×10^{-5}$ |
| 9322 | WRAP53 | 0.33 | 0.01 | 0.31 | 0.073 |
| 9323 | FLVCR1-DT | 0.58 | 0.01 | 0.02 | 0.948 |
| 9324 | RAB7B | 0.88 | 0.01 | 0.05 | 0.769 |
| 9325 | EVI5L | 0.54 | 0.01 | 0.08 | 0.386 |
| 9326 | ENSG00000224205.2 | 1.81 | 0.01 | 0.47 | 0.509 |
| 9327 | NKX1-1 | -1.67 | 0.01 | -0.46 | 0.391 |
| 9328 | PABPC1L | 0.37 | 0.01 | 0.40 | 0.027 |
| 9329 | C2ORF15 | 1.38 | 0.01 | 1.41 | 0.03 |
| 9330 | ENSG00000258454.1 | -1.59 | 0.01 | -0.14 | 0.906 |
| 9331 | NBPF11 | -0.38 | 0.01 | -0.40 | 0.01 |
| 9332 | MAMDC2-AS1 | -1.17 | 0.01 | -1.20 | 0.046 |
| 9333 | NOXA1 | 0.81 | 0.01 | -0.03 | 0.915 |
| 9334 | ENSG00000287569.1 | 1.48 | 0.01 | 1.80 | 0.036 |
| 9335 | MAPRE3 | 0.34 | 0.01 | 0.11 | 0.287 |
| 9336 | CCNQ | 0.26 | 0.01 | 0.05 | 0.668 |
| 9337 | SOX5 | -2.72 | 0.01 | 0.36 | 0.717 |
| 9338 | HOXC6 | 0.54 | 0.01 | 0.42 | $2.0×10^{-4}$ |
| 9339 | AKR1B15 | 1.52 | 0.01 | 2.20 | 0.005 |
| 9340 | LINC01001 | -0.80 | 0.01 | 0.04 | 0.869 |
| 9341 | SRGAP3 | -0.56 | 0.01 | -0.57 | $9.5×10^{-4}$ |
| 9342 | TARS2 | -0.35 | 0.01 | -0.49 | $2.4×10^{-5}$ |
| 9343 | ENSG00000280161.1 | 0.88 | 0.01 | 0.54 | 0.171 |
| 9344 | DCN | -0.33 | 0.01 | -0.48 | $2.5×10^{-4}$ |
| 9345 | TRPM6 | 1.36 | 0.01 | 2.55 | 0.002 |
| 9346 | ENSG00000165121.12 | -0.77 | 0.01 | -0.31 | 0.623 |
| 9347 | PI4KAP1 | 0.40 | 0.01 | 0.48 | $2.0×10^{-4}$ |

| Rank | Gene identifier | Versus all log2FC | Versus all q value | Versus healthy log2FC | Versus healthy q value |
| --- | --- | --- | --- | --- | --- |
| 9348 | MED22 | -0.43 | 0.01 | -0.73 | $1.5×10^{-5}$ |
| 9349 | KLHDC7B | 1.99 | 0.01 | 4.39 | $8.6×10^{-5}$ |
| 9350 | EPO | 1.67 | 0.01 | 1.09 | 0.208 |
| 9351 | LINC01050 | 1.23 | 0.01 | 0.85 | 0.114 |
| 9352 | ZNF652-AS1 | 1.12 | 0.01 | 0.28 | 0.631 |
| 9353 | DLG5 | -0.44 | 0.01 | -0.54 | $4.0×10^{-4}$ |
| 9354 | PEDS1-UBE2V1 | 2.27 | 0.01 | 4.11 | 0.005 |
| 9355 | TSPAN19 | 1.83 | 0.01 | 2.64 | 0.001 |
| 9356 | FANCI | -0.42 | 0.01 | -0.65 | $2.8×10^{-5}$ |
| 9357 | ENSG00000205959.4 | 0.85 | 0.01 | 1.18 | 0.016 |
| 9358 | ENSG00000238035.8 | -1.05 | 0.01 | -0.23 | 0.656 |
| 9359 | FBXO44 | 0.52 | 0.01 | 0.49 | $2.0×10^{-5}$ |
| 9360 | ENSG00000272226.1 | 1.43 | 0.01 | 1.52 | 0.043 |
| 9361 | ENSG00000273734.1 | 1.74 | 0.01 | 1.86 | 0.095 |
| 9362 | PLRG1 | -0.18 | 0.01 | -0.15 | 0.08 |
| 9363 | RPUSD3 | 0.47 | 0.01 | 0.02 | 0.877 |
| 9364 | COMMD8 | 0.27 | 0.01 | 0.03 | 0.808 |
| 9365 | POC1B | -0.26 | 0.01 | -0.36 | $4.7×10^{-4}$ |
| 9366 | LINC02204 | -2.10 | 0.01 | -2.41 | 0.004 |
| 9367 | PXMP4 | 0.83 | 0.01 | -0.06 | 0.643 |
| 9368 | ENSG00000289639.1 | 1.11 | 0.01 | 1.65 | 0.014 |
| 9369 | ENSG00000277496.1 | -0.85 | 0.01 | -0.77 | 0.005 |
| 9370 | AGPAT5 | 0.96 | 0.01 | 0.88 | $6.9×10^{-6}$ |
| 9371 | NINJ1 | 0.94 | 0.01 | 1.79 | $4.8×10^{-8}$ |
| 9372 | RNF149 | -0.99 | 0.01 | -0.37 | $3.8×10^{-4}$ |
| 9373 | CLINT1 | -0.41 | 0.01 | -0.35 | $2.5×10^{-4}$ |
| 9374 | ENSG00000289447.1 | 1.60 | 0.01 | 2.38 | 0.002 |
| 9375 | MAX | -0.54 | 0.01 | -0.03 | 0.691 |
| 9376 | GNA11 | 0.21 | 0.01 | 0.09 | 0.335 |
| 9377 | ADM-DT | -1.16 | 0.01 | -0.70 | 0.064 |
| 9378 | RIMKLB | -0.95 | 0.01 | -0.22 | 0.194 |
| 9379 | ENSG00000255054.3 | 1.38 | 0.01 | 1.47 | 0.146 |
| 9380 | LYL1 | 0.94 | 0.01 | 0.95 | 0.005 |
| 9381 | CYP1B1 | -0.59 | 0.01 | -0.38 | 0.052 |
| 9382 | GPR180 | -0.77 | 0.01 | -0.38 | $5.3×10^{-4}$ |
| 9383 | DISC1-IT1 | 1.41 | 0.01 | 2.24 | 0.004 |
| 9384 | RPSAP53 | 0.50 | 0.01 | 0.11 | 0.577 |
| 9385 | IL21R | 1.22 | 0.01 | 0.08 | 0.762 |
| 9386 | ANTKMT | 0.32 | 0.01 | -0.03 | 0.834 |
| 9387 | RRS1 | 0.62 | 0.01 | 1.07 | $5.5×10^{-5}$ |
| 9388 | ZNFX1 | -1.60 | 0.01 | -0.52 | $7.4×10^{-5}$ |
| 9389 | ENSG00000277687.1 | -1.43 | 0.01 | -0.80 | 0.41 |
| 9390 | RBM15 | 0.39 | 0.01 | 0.51 | 0.001 |
| 9391 | ENSG00000225637.1 | 1.67 | 0.01 | 2.60 | $4.5×10^{-4}$ |
| 9392 | ZKSCAN5 | -0.28 | 0.01 | -0.09 | 0.318 |
| 9393 | ENSG00000206195.11 | -1.19 | 0.01 | -0.64 | 0.05 |
| 9394 | PCDHA7 | 1.16 | 0.01 | 1.60 | 0.035 |
| 9395 | HIGD2B | 1.56 | 0.01 | 2.26 | 0.004 |
| 9396 | SPNS3 | 1.38 | 0.01 | 1.07 | 0.229 |
| 9397 | UBXN7 | -0.33 | 0.01 | -0.44 | 0.002 |

| Rank | Gene identifier | Versus all log2FC | Versus all q value | Versus healthy log2FC | Versus healthy q value |
| --- | --- | --- | --- | --- | --- |
| 9398 | VPS16 | -0.50 | 0.01 | -0.64 | $1.9×10^{-5}$ |
| 9399 | LGR6 | 1.34 | 0.01 | 2.05 | 0.007 |
| 9400 | AGTPBP1 | -0.54 | 0.01 | -0.91 | $6.0×10^{-5}$ |
| 9401 | MIR3648-1 | -1.84 | 0.01 | -1.61 | 0.035 |
| 9402 | ENSG00000286367.1 | 1.33 | 0.01 | 1.27 | 0.26 |
| 9403 | NADSYN1 | 0.36 | 0.01 | 0.14 | 0.06 |
| 9404 | MZT2B | 0.33 | 0.01 | 0.18 | 0.106 |
| 9405 | NEDD1 | -0.90 | 0.01 | -0.63 | $3.7×10^{-4}$ |
| 9406 | YEATS2 | -1.02 | 0.01 | -0.67 | $1.1×10^{-4}$ |
| 9407 | ENSG00000289231.1 | 1.36 | 0.01 | 0.74 | 0.562 |
| 9408 | MYO5B | -1.73 | 0.01 | 0.24 | 0.756 |
| 9409 | ENSG00000261915.6 | 2.24 | 0.01 | 2.01 | 0.176 |
| 9410 | CACNA1A | -0.59 | 0.01 | -0.18 | 0.482 |
| 9411 | RARA | 0.46 | 0.01 | 0.72 | $1.9×10^{-4}$ |
| 9412 | ENSG00000244459.3 | 0.82 | 0.01 | 0.32 | 0.315 |
| 9413 | ABCB8 | 0.26 | 0.01 | 0.01 | 0.921 |
| 9414 | ENSG00000283633.1 | 0.43 | 0.01 | 0.06 | 0.852 |
| 9415 | ENSG00000215692.2 | 1.20 | 0.01 | 1.53 | 0.025 |
| 9416 | ENSG00000279827.1 | 1.24 | 0.01 | 1.93 | 0.012 |
| 9417 | ENSG00000286118.1 | 1.46 | 0.01 | 1.42 | 0.13 |
| 9418 | RUFY1 | -0.47 | 0.01 | -0.64 | $5.1×10^{-5}$ |
| 9419 | CCDC88C | 1.42 | 0.01 | 2.17 | 0.015 |
| 9420 | PPP6R1 | -0.20 | 0.01 | -0.21 | 0.005 |
| 9421 | RPS14 | 0.25 | 0.01 | 0.09 | 0.361 |
| 9422 | KIAA1217 | -0.56 | 0.01 | -0.86 | $2.5×10^{-4}$ |
| 9423 | SMIM2-AS1 | 1.29 | 0.01 | 0.75 | 0.209 |
| 9424 | TRMT61A | 0.65 | 0.01 | 1.10 | $1.2×10^{-4}$ |
| 9425 | LINC01971 | 1.57 | 0.01 | 2.34 | 0.004 |
| 9426 | METTL22 | 0.23 | 0.01 | 0.21 | 0.128 |
| 9427 | ITGB4 | 1.07 | 0.01 | 0.72 | 0.016 |
| 9428 | CYP24A1 | -2.33 | 0.01 | -0.17 | 0.856 |
| 9429 | ENSG00000264548.1 | 1.29 | 0.01 | 2.08 | 0.011 |
| 9430 | LIG1 | 0.37 | 0.01 | 0.05 | 0.756 |
| 9431 | NPIPB9 | 1.85 | 0.01 | 2.78 | 0.006 |
| 9432 | ENSG00000261393.1 | 1.18 | 0.01 | 1.63 | 0.035 |
| 9433 | RAD9A | -0.78 | 0.01 | -0.12 | 0.437 |
| 9434 | ENPP2 | -0.41 | 0.01 | -0.25 | 0.005 |
| 9435 | ENSG00000231612.1 | -1.25 | 0.01 | -0.80 | 0.224 |
| 9436 | RPGRIP1L | -0.52 | 0.01 | -0.84 | $2.6×10^{-4}$ |
| 9437 | AADAC | 1.41 | 0.01 | 2.60 | 0.001 |
| 9438 | DECR1 | -0.61 | 0.01 | -0.22 | 0.004 |
| 9439 | BHLHB9 | -0.79 | 0.01 | -0.82 | $4.1×10^{-5}$ |
| 9440 | ENSG00000270012.1 | 0.75 | 0.01 | 1.19 | 0.004 |
| 9441 | SRPRA | 0.30 | 0.01 | 0.17 | 0.033 |
| 9442 | CYB561D2 | 0.44 | 0.01 | 0.36 | 0.027 |
| 9443 | ENSG00000263345.1 | -1.44 | 0.01 | -0.91 | 0.242 |
| 9444 | ENSG00000259539.1 | 1.10 | 0.01 | 1.02 | 0.05 |
| 9445 | PCSK4 | 0.78 | 0.01 | 0.39 | 0.044 |
| 9446 | TTC6 | -1.46 | 0.01 | -0.85 | 0.191 |
| 9447 | SAP30 | -0.59 | 0.01 | -0.86 | $1.2×10^{-4}$ |

| Rank | Gene identifier | Versus all log2FC | Versus all q value | Versus healthy log2FC | Versus healthy q value |
|---|---|---|---|---|---|
| 9448 | EOLA2 | 0.33 | 0.01 | 0.49 | $4.5×10^{-4}$ |
| 9449 | ENSG00000273240.1 | 1.43 | 0.01 | 2.52 | 0.004 |
| 9450 | LINC02094 | 1.13 | 0.011 | 1.47 | 0.084 |
| 9451 | CCDC96 | -0.46 | 0.011 | -0.56 | 0.033 |
| 9452 | TGFBRAP1 | 0.43 | 0.011 | 0.19 | 0.033 |
| 9453 | XCR1 | 1.26 | 0.011 | 0.71 | 0.202 |
| 9454 | MYH9 | -0.30 | 0.011 | -0.49 | $1.9×10^{-5}$ |
| 9455 | FAM162A | 0.53 | 0.011 | 0.24 | 0.039 |
| 9456 | RNASEH2B-AS1 | 1.02 | 0.011 | 1.25 | 0.006 |
| 9457 | ENSG00000289562.1 | 0.55 | 0.011 | 0.08 | 0.718 |
| 9458 | LINC02288 | 1.22 | 0.011 | 1.55 | 0.098 |
| 9459 | CLEC16A | -0.22 | 0.011 | -0.31 | 0.002 |
| 9460 | WDR31 | 0.61 | 0.011 | 0.16 | 0.336 |
| 9461 | CCT6B | -0.60 | 0.011 | -0.94 | $1.9×10^{-4}$ |
| 9462 | LONRF2 | 1.39 | 0.011 | 2.54 | 0.004 |
| 9463 | HPCAL1 | 0.29 | 0.011 | 0.27 | 0.005 |
| 9464 | CSK | 0.35 | 0.011 | 0.31 | 0.046 |
| 9465 | ZNF681 | -0.73 | 0.011 | -0.60 | 0.111 |
| 9466 | ENSG00000287054.1 | 1.52 | 0.011 | 1.11 | 0.176 |
| 9467 | OXER1 | 1.61 | 0.011 | 1.71 | 0.061 |
| 9468 | ENSG00000255320.2 | 0.97 | 0.011 | 0.94 | 0.054 |
| 9469 | ENSG00000275345.1 | 1.44 | 0.011 | 1.57 | 0.045 |
| 9470 | AK4P3 | -0.93 | 0.011 | -0.91 | 0.085 |
| 9471 | CFLAR | -0.97 | 0.011 | -0.19 | 0.271 |
| 9472 | MGST2 | 0.80 | 0.011 | 0.86 | $1.4×10^{-5}$ |
| 9473 | TBX20 | -0.96 | 0.011 | -0.64 | 0.227 |
| 9474 | DNAJC19 | -0.35 | 0.011 | -0.38 | 0.006 |
| 9475 | ARF4-AS1 | 1.07 | 0.011 | 1.28 | 0.011 |
| 9476 | BBS2 | -0.46 | 0.011 | -0.83 | $3.3×10^{-5}$ |
| 9477 | CDK5RAP2 | -0.34 | 0.011 | -0.46 | $1.1×10^{-4}$ |
| 9478 | ENSG00000268472.2 | 1.32 | 0.011 | 1.46 | 0.074 |
| 9479 | ENSG00000289127.1 | 1.38 | 0.011 | 1.45 | 0.027 |
| 9480 | STK39 | -0.74 | 0.011 | -0.58 | $1.6×10^{-5}$ |
| 9481 | FBXO5 | -0.57 | 0.011 | -0.72 | $2.1×10^{-5}$ |
| 9482 | ZNF572 | -0.57 | 0.011 | -0.62 | 0.011 |
| 9483 | ENSG00000251211.1 | 0.75 | 0.011 | 0.92 | 0.047 |
| 9484 | ZNF565 | -0.33 | 0.011 | -0.31 | 0.082 |
| 9485 | IGSF8 | 0.72 | 0.011 | 1.24 | $4.0×10^{-7}$ |
| 9486 | ENSG00000260430.2 | 1.22 | 0.011 | 1.07 | 0.08 |
| 9487 | PSMC1P1 | -0.32 | 0.011 | -0.15 | 0.295 |
| 9488 | HPS1 | 0.24 | 0.011 | 0.07 | 0.287 |
| 9489 | ZNF512 | -0.33 | 0.011 | -0.47 | $7.1×10^{-4}$ |
| 9490 | POMP | -0.50 | 0.011 | -0.15 | 0.065 |
| 9491 | ENSG00000178605.13 | -0.30 | 0.011 | -0.58 | $1.6×10^{-6}$ |
| 9492 | ENSG00000229720.1 | 1.45 | 0.011 | 0.68 | 0.289 |
| 9493 | ENSG00000269927.1 | 1.41 | 0.011 | 2.06 | $8.5×10^{-4}$ |
| 9494 | TMLHE | -0.47 | 0.011 | -0.75 | $5.1×10^{-5}$ |
| 9495 | MADCAM1-AS1 | 1.10 | 0.011 | 1.09 | 0.015 |
| 9496 | PLXNB3 | 0.49 | 0.011 | 0.19 | 0.046 |
| 9497 | METTL9 | -0.19 | 0.011 | -0.24 | $5.5×10^{-4}$ |

| Rank | Gene identifier | Versus all log2FC | Versus all q value | Versus healthy log2FC | Versus healthy q value |
| --- | --- | --- | --- | --- | --- |
| 9498 | ENSG00000151303.11 | 0.74 | 0.011 | 1.28 | 0.009 |
| 9499 | FZD6 | 0.33 | 0.011 | 0.05 | 0.67 |
| 9500 | HIPK3 | -0.51 | 0.011 | -0.22 | 0.104 |
| 9501 | YBX1P10 | 0.91 | 0.011 | 0.56 | 0.217 |
| 9502 | ACTL8 | 0.99 | 0.011 | 1.21 | 0.023 |
| 9503 | ENSG00000287729.1 | 1.44 | 0.011 | 1.52 | 0.054 |
| 9504 | SLCO4A1 | 1.19 | 0.011 | 2.02 | $7.0×10^{-4}$ |
| 9505 | ENSG00000286098.1 | 2.50 | 0.011 | 4.30 | 0.005 |
| 9506 | PLG | -1.42 | 0.011 | -0.48 | 0.574 |
| 9507 | ENSG00000285727.1 | -1.17 | 0.011 | -0.98 | 0.108 |
| 9508 | ENSG00000286756.2 | 1.61 | 0.011 | 2.00 | 0.031 |
| 9509 | PROSER2 | 0.56 | 0.011 | 0.80 | $1.3×10^{-4}$ |
| 9510 | ENSG00000278212.3 | -0.56 | 0.011 | -0.08 | 0.762 |
| 9511 | TRIM23 | -0.40 | 0.011 | -0.35 | 0.01 |
| 9512 | RPL36A-HNRNPH2 | 0.34 | 0.011 | 0.64 | 0.002 |
| 9513 | DPF2 | 0.24 | 0.011 | 0.38 | $1.1×10^{-4}$ |
| 9514 | WBP4 | -0.41 | 0.011 | -0.17 | 0.077 |
| 9515 | ZNF563 | 0.39 | 0.011 | 0.30 | 0.091 |
| 9516 | ENSG00000287601.1 | 1.45 | 0.011 | 2.71 | $3.6×10^{-4}$ |
| 9517 | TNS4 | 1.39 | 0.011 | 3.18 | $3.0×10^{-7}$ |
| 9518 | ENSG00000261342.1 | 1.16 | 0.011 | 0.77 | 0.123 |
| 9519 | ZNF569 | -0.37 | 0.011 | -0.52 | $2.3×10^{-4}$ |
| 9520 | ZSCAN9 | 0.43 | 0.011 | 0.53 | $4.9×10^{-4}$ |
| 9521 | ENSG00000279092.1 | 1.34 | 0.011 | 2.33 | 0.002 |
| 9522 | SMN1 | -0.50 | 0.011 | -0.37 | 0.014 |
| 9523 | DGKZP1 | 1.49 | 0.011 | 1.31 | 0.171 |
| 9524 | IGSF5 | 1.45 | 0.011 | 2.50 | $7.7×10^{-4}$ |
| 9525 | LINC01497 | -1.39 | 0.011 | -1.35 | 0.126 |
| 9526 | USP28 | -1.12 | 0.011 | -0.45 | 0.006 |
| 9527 | LRRC8C | -0.41 | 0.011 | -0.48 | $4.9×10^{-4}$ |
| 9528 | LAX1 | 1.44 | 0.011 | 2.20 | 0.003 |
| 9529 | FTL | 0.40 | 0.011 | 0.07 | 0.461 |
| 9530 | FKBP4 | 0.57 | 0.011 | 0.45 | 0.001 |
| 9531 | CCDC149 | -0.52 | 0.011 | -0.76 | $1.5×10^{-4}$ |
| 9532 | LINC02099 | 1.48 | 0.011 | 2.43 | $6.2×10^{-4}$ |
| 9533 | ENSG00000284976.1 | 2.35 | 0.011 | -0.22 | 0.467 |
| 9534 | CACNG2 | -1.77 | 0.011 | -2.07 | 0.011 |
| 9535 | ENSG00000286748.1 | -1.87 | 0.011 | -1.06 | 0.283 |
| 9536 | S100A13 | 0.30 | 0.011 | 0.26 | 0.029 |
| 9537 | FILIP1 | 1.49 | 0.011 | 1.21 | $3.2×10^{-4}$ |
| 9538 | SPRTN | 0.33 | 0.011 | 0.38 | $5.8×10^{-4}$ |
| 9539 | POLQ | -0.66 | 0.011 | -1.07 | $2.3×10^{-6}$ |
| 9540 | SLC16A13 | 0.59 | 0.011 | 0.11 | 0.678 |
| 9541 | FGF9 | 1.71 | 0.011 | 2.15 | 0.003 |
| 9542 | PLAT | 0.56 | 0.011 | 0.86 | $1.5×10^{-6}$ |
| 9543 | SAR1A | -0.93 | 0.011 | -0.31 | 0.011 |
| 9544 | SNRK | -0.43 | 0.011 | -0.11 | 0.435 |
| 9545 | ESF1 | -0.77 | 0.011 | -0.46 | $3.8×10^{-5}$ |
| 9546 | STKLD1 | 0.91 | 0.011 | 0.40 | 0.114 |
| 9547 | TNFRSF14-AS1 | 0.89 | 0.011 | 1.67 | $6.9×10^{-5}$ |

| Rank | Gene identifier | Versus all log2FC | Versus all q value | Versus healthy log2FC | Versus healthy q value |
| --- | --- | --- | --- | --- | --- |
| 9548 | ZCCHC4 | -0.29 | 0.011 | -0.34 | 0.013 |
| 9549 | DHRS7 | 0.35 | 0.011 | 0.20 | 0.014 |
| 9550 | RN7SL274P | 1.24 | 0.011 | 1.87 | 0.001 |
| 9551 | NOLC1 | 0.42 | 0.011 | 0.68 | $2.2×10^{-6}$ |
| 9552 | CCL27 | 1.84 | 0.011 | 2.62 | 0.02 |
| 9553 | ENSG00000268205.1 | -0.51 | 0.011 | -0.43 | 0.012 |
| 9554 | TNNT3 | 1.61 | 0.011 | 1.38 | 0.224 |
| 9555 | ADA2 | 0.48 | 0.011 | 0.19 | 0.163 |
| 9556 | ENSG00000288076.1 | -1.86 | 0.011 | -0.15 | 0.806 |
| 9557 | SMG1P7 | 1.01 | 0.011 | 1.24 | $2.2×10^{-4}$ |
| 9558 | LINC01939 | 1.19 | 0.011 | 1.69 | 0.013 |
| 9559 | LINC01416 | 1.37 | 0.011 | 1.47 | 0.03 |
| 9560 | C19ORF48 | 0.61 | 0.011 | 0.58 | 0.023 |
| 9561 | SPNS2 | -2.26 | 0.011 | -0.64 | 0.533 |
| 9562 | ENSG00000236366.3 | 1.25 | 0.011 | 1.77 | 0.025 |
| 9563 | DCTN1 | 0.44 | 0.011 | 0.13 | 0.038 |
| 9564 | ENSG00000249959.6 | 1.67 | 0.011 | 2.33 | 0.005 |
| 9565 | PKLR | 1.55 | 0.011 | 1.40 | 0.111 |
| 9566 | FSCN2 | -1.76 | 0.011 | -0.93 | 0.38 |
| 9567 | ENSG00000272862.1 | 1.53 | 0.011 | 2.40 | 0.001 |
| 9568 | SNRPF | 0.35 | 0.011 | 0.38 | 0.012 |
| 9569 | PRR7-AS1 | 1.29 | 0.011 | 1.64 | 0.066 |
| 9570 | GLTPD2 | 1.40 | 0.012 | 1.82 | 0.023 |
| 9571 | AHRR | -0.57 | 0.012 | -0.98 | $1.2×10^{-6}$ |
| 9572 | UGCG | -1.14 | 0.012 | -0.30 | 0.073 |
| 9573 | LARGE2 | 1.69 | 0.012 | 1.67 | 0.055 |
| 9574 | KATNB1 | 0.31 | 0.012 | 0.08 | 0.456 |
| 9575 | MED15 | -0.25 | 0.012 | -0.09 | 0.19 |
| 9576 | MUC20 | 0.70 | 0.012 | 1.10 | 0.079 |
| 9577 | RPS14P8 | 1.15 | 0.012 | 0.90 | 0.24 |
| 9578 | PEX7 | 0.30 | 0.012 | 0.09 | 0.587 |
| 9579 | DDR1 | 0.63 | 0.012 | 0.83 | $2.6×10^{-6}$ |
| 9580 | PITPNM1 | 0.49 | 0.012 | 0.33 | 0.001 |
| 9581 | SLC2A6 | -0.66 | 0.012 | -0.39 | $5.0×10^{-4}$ |
| 9582 | ECI2-DT | 0.66 | 0.012 | 0.80 | 0.064 |
| 9583 | TCEANC | 0.41 | 0.012 | 0.05 | 0.806 |
| 9584 | ENSG00000279198.1 | 0.84 | 0.012 | 1.54 | $9.2×10^{-5}$ |
| 9585 | RXFP1 | -2.83 | 0.012 | -1.68 | 0.01 |
| 9586 | ENSG00000260418.1 | 1.40 | 0.012 | 2.87 | $5.6×10^{-4}$ |
| 9587 | GCNT1 | -0.88 | 0.012 | -0.77 | 0.001 |
| 9588 | NFYA | -0.26 | 0.012 | -0.23 | 0.097 |
| 9589 | TBC1D20 | -0.25 | 0.012 | -0.33 | 0.01 |
| 9590 | RPL7L1P3 | 1.58 | 0.012 | 0.86 | 0.234 |
| 9591 | ZBTB44 | -0.28 | 0.012 | -0.33 | 0.008 |
| 9592 | LINC00551 | 1.21 | 0.012 | 0.99 | 0.187 |
| 9593 | ENSG00000287903.1 | 1.11 | 0.012 | 1.12 | 0.122 |
| 9594 | ENSG00000272823.1 | -1.48 | 0.012 | -1.57 | 0.091 |
| 9595 | ACER3 | -0.28 | 0.012 | -0.36 | $7.1×10^{-4}$ |
| 9596 | CCDC40 | 0.46 | 0.012 | 0.46 | 0.017 |
| 9597 | LMAN1 | 0.30 | 0.012 | 0.11 | 0.172 |

| Rank | Gene identifier | Versus all log2FC | Versus all q value | Versus healthy log2FC | Versus healthy q value |
|---|---|---|---|---|---|
| 9598 | C5ORF34 | -0.54 | 0.012 | -0.76 | 0.002 |
| 9599 | NDUFA9 | -0.52 | 0.012 | -0.36 | $3.0×10^{-4}$ |
| 9600 | WDR41 | -0.36 | 0.012 | -0.49 | $1.2×10^{-4}$ |
| 9601 | E2F4 | -0.33 | 0.012 | -0.07 | 0.453 |
| 9602 | ZNRF3-AS1 | 1.11 | 0.012 | 1.54 | 0.031 |
| 9603 | ADAMTS7 | 0.46 | 0.012 | 0.43 | 0.006 |
| 9604 | OGFRL1 | 0.56 | 0.012 | 0.76 | $8.9×10^{-8}$ |
| 9605 | LRPAP1 | 0.50 | 0.012 | 0.45 | $8.4×10^{-5}$ |
| 9606 | CLCNKA | 1.58 | 0.012 | 2.63 | 0.003 |
| 9607 | ODF1 | 2.05 | 0.012 | 2.88 | $5.3×10^{-4}$ |
| 9608 | ENSG00000286638.1 | 1.04 | 0.012 | 1.15 | 0.027 |
| 9609 | TMEM198 | 0.42 | 0.012 | 0.81 | $8.1×10^{-4}$ |
| 9610 | NOTCH1 | 0.39 | 0.012 | 0.66 | $1.6×10^{-4}$ |
| 9611 | ENSG00000269189.1 | 1.10 | 0.012 | 0.83 | 0.385 |
| 9612 | ENSG00000271547.1 | 1.37 | 0.012 | 1.09 | 0.141 |
| 9613 | PCDHB6 | 1.42 | 0.012 | 0.07 | 0.916 |
| 9614 | STIM2 | -0.36 | 0.012 | -0.15 | 0.174 |
| 9615 | ELK3 | -0.33 | 0.012 | -0.42 | $7.6×10^{-6}$ |
| 9616 | RFWD3 | -0.24 | 0.012 | -0.23 | 0.02 |
| 9617 | ENSG00000243696.5 | 1.33 | 0.012 | 3.47 | $5.5×10^{-5}$ |
| 9618 | CNNM1 | 0.59 | 0.012 | 0.64 | 0.006 |
| 9619 | WDR75 | -0.54 | 0.012 | -0.06 | 0.531 |
| 9620 | ANKS1A | -0.44 | 0.012 | -0.37 | 0.003 |
| 9621 | ENSG00000286016.1 | 1.13 | 0.012 | 1.44 | 0.014 |
| 9622 | PYGL | 0.34 | 0.012 | -0.00 | 0.999 |
| 9623 | SDR42E2 | 1.39 | 0.012 | 1.24 | 0.115 |
| 9624 | ENSG00000223695.1 | 1.45 | 0.012 | 1.84 | 0.027 |
| 9625 | PURPL | 0.96 | 0.012 | 0.79 | 0.04 |
| 9626 | PDPR | -0.23 | 0.012 | -0.23 | 0.022 |
| 9627 | STXBP1 | 0.34 | 0.012 | 0.07 | 0.362 |
| 9628 | TATDN3 | -0.35 | 0.012 | -0.57 | $3.0×10^{-4}$ |
| 9629 | DTX3 | 0.49 | 0.012 | 0.40 | 0.03 |
| 9630 | LINC00402 | 1.63 | 0.012 | 3.00 | $1.4×10^{-4}$ |
| 9631 | EBAG9 | -0.48 | 0.012 | -0.06 | 0.71 |
| 9632 | ENSG00000275799.1 | 1.25 | 0.012 | 1.35 | 0.044 |
| 9633 | LRP4 | 0.40 | 0.012 | 0.19 | 0.11 |
| 9634 | ZNF837 | 0.55 | 0.012 | 0.14 | 0.551 |
| 9635 | RNASE7 | 2.39 | 0.012 | 3.71 | $1.2×10^{-4}$ |
| 9636 | RGS17P1 | -1.47 | 0.012 | -1.67 | 0.035 |
| 9637 | CBX7 | 0.78 | 0.012 | 0.03 | 0.868 |
| 9638 | ADAMTS9-AS2 | -1.25 | 0.012 | -0.70 | 0.141 |
| 9639 | PPM1F | 0.30 | 0.012 | 0.10 | 0.171 |
| 9640 | SDF4 | 0.26 | 0.012 | 0.19 | 0.012 |
| 9641 | CEBPB-AS1 | 0.89 | 0.012 | 1.51 | 0.006 |
| 9642 | GKAP1 | -0.47 | 0.012 | -0.21 | 0.469 |
| 9643 | NAP1L1 | -0.29 | 0.012 | -0.45 | $2.2×10^{-5}$ |
| 9644 | PRR7 | 0.47 | 0.012 | 0.12 | 0.573 |
| 9645 | ENSG00000288988.1 | 1.12 | 0.012 | 1.76 | 0.002 |
| 9646 | FHL2 | 0.54 | 0.012 | 0.68 | 0.004 |
| 9647 | ENSG00000288675.1 | 0.59 | 0.012 | 0.15 | 0.676 |

| Rank | Gene identifier | Versus all log2FC | Versus all q value | Versus healthy log2FC | Versus healthy q value |
| --- | --- | --- | --- | --- | --- |
| 9648 | COG8 | 0.40 | 0.012 | 0.13 | 0.121 |
| 9649 | GTF2IRD2B | 0.25 | 0.012 | 0.16 | 0.119 |
| 9650 | ENSG00000286733.1 | 1.51 | 0.012 | 1.99 | 0.049 |
| 9651 | EMB | 0.50 | 0.012 | 0.11 | 0.407 |
| 9652 | GNPDA1 | 0.99 | 0.012 | 0.83 | $1.2×10^{-6}$ |
| 9653 | RAB38 | 0.61 | 0.012 | 1.02 | 0.012 |
| 9654 | COL20A1 | 2.04 | 0.012 | 2.57 | 0.017 |
| 9655 | NAE1 | -0.37 | 0.012 | -0.60 | $2.4×10^{-5}$ |
| 9656 | GOLGA8K | 1.73 | 0.012 | 4.05 | $2.5×10^{-5}$ |
| 9657 | PSMD1 | -0.31 | 0.012 | -0.57 | $1.9×10^{-5}$ |
| 9658 | LINC02913 | 1.41 | 0.012 | 1.76 | 0.011 |
| 9659 | ENSG00000247033.1 | 1.35 | 0.012 | 1.89 | 0.004 |
| 9660 | PRL | 1.33 | 0.012 | 1.24 | 0.071 |
| 9661 | PNPT1P1 | -1.39 | 0.012 | -1.04 | 0.122 |
| 9662 | ENSG00000285336.1 | -1.55 | 0.012 | -0.36 | 0.726 |
| 9663 | ERFL | -2.41 | 0.012 | -0.55 | 0.595 |
| 9664 | ENSG00000236252.2 | 1.04 | 0.012 | 0.84 | 0.419 |
| 9665 | PBX3 | -0.63 | 0.012 | -1.04 | $2.0×10^{-5}$ |
| 9666 | ENSG00000242375.1 | 1.30 | 0.012 | 0.66 | 0.614 |
| 9667 | ENSG00000285517.1 | 0.49 | 0.012 | 0.61 | 0.013 |
| 9668 | SUMF1 | 0.75 | 0.012 | 0.07 | 0.486 |
| 9669 | ENSG00000267082.1 | 1.40 | 0.012 | 1.68 | 0.036 |
| 9670 | TGIF2 | -0.88 | 0.012 | -0.24 | 0.265 |
| 9671 | JRKL | -0.30 | 0.012 | -0.45 | 0.002 |
| 9672 | SNF8 | 0.21 | 0.012 | 0.02 | 0.897 |
| 9673 | RNU6ATAC | 1.09 | 0.012 | 1.34 | 0.021 |
| 9674 | ENSG00000257159.1 | 1.18 | 0.012 | 0.91 | 0.299 |
| 9675 | SLC16A1-AS1 | -0.51 | 0.012 | -0.21 | 0.321 |
| 9676 | PRELID1P6 | 0.68 | 0.012 | 0.54 | 0.062 |
| 9677 | DTNB | -0.46 | 0.012 | -0.35 | 0.026 |
| 9678 | CPNE4 | -2.17 | 0.012 | -0.72 | 0.406 |
| 9679 | ENSG00000288554.1 | 1.37 | 0.012 | 1.37 | 0.079 |
| 9680 | TTC12 | -0.38 | 0.012 | -0.47 | 0.023 |
| 9681 | ENSG00000266993.3 | 1.27 | 0.012 | 1.39 | 0.097 |
| 9682 | NCS1 | 0.53 | 0.012 | 0.28 | 0.002 |
| 9683 | LZTS1 | 1.18 | 0.012 | 1.06 | 0.078 |
| 9684 | MRPL48 | -0.30 | 0.012 | -0.49 | $7.6×10^{-4}$ |
| 9685 | CXXC4 | 1.72 | 0.012 | 3.82 | $1.7×10^{-5}$ |
| 9686 | KLHL10 | 1.29 | 0.012 | 0.83 | 0.238 |
| 9687 | CAHM | 0.85 | 0.012 | 1.87 | 0.005 |
| 9688 | ENSG00000288996.1 | 1.71 | 0.013 | 1.94 | 0.05 |
| 9689 | CBY1 | 0.57 | 0.013 | 0.07 | 0.538 |
| 9690 | ENSG00000253182.1 | 1.25 | 0.013 | 2.01 | 0.007 |
| 9691 | ADAMTS9 | -1.93 | 0.013 | -0.48 | 0.071 |
| 9692 | ENSG00000217825.2 | 2.37 | 0.013 | 3.77 | $2.6×10^{-5}$ |
| 9693 | MANSC1 | 0.61 | 0.013 | 0.38 | 0.015 |
| 9694 | RNF182 | 0.50 | 0.013 | 0.29 | 0.065 |
| 9695 | HMGB1P5 | 0.38 | 0.013 | 0.25 | 0.078 |
| 9696 | COX6B1P4 | 1.10 | 0.013 | 1.22 | 0.106 |
| 9697 | MCUB | -0.99 | 0.013 | -0.93 | $6.0×10^{-6}$ |

| Rank | Gene identifier | Versus all log2FC | Versus all q value | Versus healthy log2FC | Versus healthy q value |
| --- | --- | --- | --- | --- | --- |
| 9698 | MAP3K12 | 0.58 | 0.013 | 0.37 | $3.3×10^{-4}$ |
| 9699 | ENSG00000285257.1 | -1.58 | 0.013 | 0.11 | 0.913 |
| 9700 | CFL1P5 | 1.30 | 0.013 | 0.61 | 0.509 |
| 9701 | LCE1A | 1.33 | 0.013 | 2.14 | 0.009 |
| 9702 | ZNF132 | -0.37 | 0.013 | -0.27 | 0.07 |
| 9703 | KCNJ2-AS1 | 0.93 | 0.013 | -0.05 | 0.872 |
| 9704 | PKD2L2-DT | 0.58 | 0.013 | 0.27 | 0.215 |
| 9705 | SLC39A11 | -0.42 | 0.013 | -0.61 | $2.7×10^{-6}$ |
| 9706 | ENSG00000226548.1 | 1.36 | 0.013 | 2.71 | 0.003 |
| 9707 | CCDC157 | 0.53 | 0.013 | 0.98 | $1.2×10^{-4}$ |
| 9708 | ADAMTS4 | 1.19 | 0.013 | 2.43 | $1.6×10^{-5}$ |
| 9709 | TAPT1-AS1 | -0.52 | 0.013 | -0.50 | 0.132 |
| 9710 | GPD2 | -1.04 | 0.013 | -0.38 | 0.002 |
| 9711 | BCL2L13 | -0.83 | 0.013 | -0.21 | 0.003 |
| 9712 | CLUHP3 | -1.32 | 0.013 | -0.39 | 0.156 |
| 9713 | LINC00571 | -0.97 | 0.013 | -0.62 | 0.154 |
| 9714 | SPATA2L | -0.33 | 0.013 | -0.23 | 0.132 |
| 9715 | CASP7 | -0.82 | 0.013 | -0.38 | 0.002 |
| 9716 | TSEN34 | -0.32 | 0.013 | -0.44 | $6.5×10^{-5}$ |
| 9717 | OR1L8 | -1.55 | 0.013 | -1.99 | 0.027 |
| 9718 | ENSG00000274184.1 | 1.45 | 0.013 | 1.76 | 0.033 |
| 9719 | CCDC127 | 0.29 | 0.013 | 0.10 | 0.259 |
| 9720 | ENSG00000271780.1 | 0.56 | 0.013 | 0.34 | 0.117 |
| 9721 | BET1 | -0.65 | 0.013 | -0.03 | 0.806 |
| 9722 | ENSG00000286496.1 | 1.22 | 0.013 | 0.53 | 0.381 |
| 9723 | RTN4R | 0.87 | 0.013 | 0.81 | 0.039 |
| 9724 | DNM1P35 | 0.95 | 0.013 | 1.14 | 0.096 |
| 9725 | MOCOS | -0.64 | 0.013 | -0.45 | $3.7×10^{-4}$ |
| 9726 | ENSG00000259865.1 | -0.66 | 0.013 | -0.41 | 0.117 |
| 9727 | ENSG00000286780.1 | -1.72 | 0.013 | -0.92 | 0.438 |
| 9728 | PGC | 1.07 | 0.013 | 0.72 | 0.503 |
| 9729 | ZNF804A | -1.21 | 0.013 | -0.38 | 0.344 |
| 9730 | ARSL | 0.65 | 0.013 | 0.44 | 0.076 |
| 9731 | KRT36 | 1.51 | 0.013 | 1.88 | 0.042 |
| 9732 | ENSG00000254607.2 | 1.32 | 0.013 | 0.42 | 0.585 |
| 9733 | RNF167 | 0.30 | 0.013 | 0.06 | 0.484 |
| 9734 | DPM1 | -0.53 | 0.013 | -0.34 | 0.001 |
| 9735 | SPX | 1.19 | 0.013 | 1.48 | 0.062 |
| 9736 | ENSG00000242068.1 | -1.29 | 0.013 | -2.34 | 0.003 |
| 9737 | LRP3 | 0.44 | 0.013 | 0.14 | 0.279 |
| 9738 | ENSG00000288021.1 | -1.42 | 0.013 | -1.18 | 0.144 |
| 9739 | NELFB | -0.38 | 0.013 | -0.66 | $2.0×10^{-7}$ |
| 9740 | ENSG00000288775.1 | 1.13 | 0.013 | 1.51 | 0.072 |
| 9741 | MSR1 | -1.56 | 0.013 | -1.06 | 0.127 |
| 9742 | RFPL4B | 1.63 | 0.013 | 3.61 | $2.8×10^{-5}$ |
| 9743 | ENSG00000204055.5 | 1.13 | 0.013 | 0.99 | 0.044 |
| 9744 | POMC | 1.02 | 0.013 | 1.16 | 0.027 |
| 9745 | LRRC23 | 0.45 | 0.013 | 0.08 | 0.551 |
| 9746 | CKAP5 | -0.29 | 0.013 | -0.55 | $1.8×10^{-4}$ |
| 9747 | TEPP | 1.77 | 0.013 | 1.96 | 0.029 |

| Rank | Gene identifier | Versus all log2FC | Versus all q value | Versus healthy log2FC | Versus healthy q value |
| --- | --- | --- | --- | --- | --- |
| 9748 | UBA5 | 0.16 | 0.013 | 0.02 | 0.806 |
| 9749 | ENSG00000235400.1 | -1.02 | 0.013 | -0.49 | 0.446 |
| 9750 | ENSG00000273483.1 | -1.49 | 0.013 | -0.55 | 0.628 |
| 9751 | MED26 | -0.28 | 0.013 | -0.07 | 0.658 |
| 9752 | ENSG00000255173.1 | 1.12 | 0.013 | 1.28 | 0.061 |
| 9753 | GOLGA6B | 1.84 | 0.013 | 1.48 | 0.247 |
| 9754 | ENSG00000231606.2 | 1.18 | 0.013 | 1.74 | 0.01 |
| 9755 | YBX1P6 | 1.17 | 0.013 | 1.31 | 0.06 |
| 9756 | POLR3D | 0.45 | 0.013 | 0.75 | $1.0×10^{-6}$ |
| 9757 | TRIM65 | 0.55 | 0.013 | 0.22 | 0.015 |
| 9758 | ENSG00000269982.1 | 1.07 | 0.013 | 1.14 | 0.077 |
| 9759 | SOST | 1.51 | 0.013 | 2.43 | 0.028 |
| 9760 | GPM6A | -1.64 | 0.013 | -0.15 | 0.806 |
| 9761 | ENSG00000285762.1 | 2.07 | 0.013 | 1.37 | 0.294 |
| 9762 | CRYBA4 | 1.35 | 0.013 | 1.75 | 0.022 |
| 9763 | ENSG00000289580.1 | 1.42 | 0.013 | 1.50 | 0.135 |
| 9764 | FAM3C2P | 0.35 | 0.013 | 0.91 | $2.4×10^{-5}$ |
| 9765 | PASD1 | 1.34 | 0.013 | 0.89 | 0.296 |
| 9766 | SUCLG1 | 0.42 | 0.013 | 0.01 | 0.939 |
| 9767 | ENSG00000277352.1 | 1.11 | 0.013 | 1.53 | 0.051 |
| 9768 | SOWAHCP2 | -1.34 | 0.013 | -1.31 | 0.061 |
| 9769 | RPS6KA6 | -0.35 | 0.013 | -0.39 | 0.033 |
| 9770 | LINC02079 | -1.26 | 0.013 | -0.72 | 0.327 |
| 9771 | ENSG00000287672.1 | 1.21 | 0.013 | 0.03 | 0.938 |
| 9772 | CHERP | 0.22 | 0.013 | 0.32 | 0.002 |
| 9773 | MIR663A | -1.73 | 0.013 | -1.38 | 0.077 |
| 9774 | METTL5 | -0.34 | 0.013 | -0.62 | $1.4×10^{-4}$ |
| 9775 | CNTN3 | -0.64 | 0.013 | -0.97 | $3.3×10^{-5}$ |
| 9776 | ENSG00000256195.3 | 1.26 | 0.013 | 1.44 | 0.083 |
| 9777 | MED12 | -0.27 | 0.013 | -0.37 | 0.011 |
| 9778 | ENSG00000285723.1 | 2.30 | 0.013 | 3.72 | 0.038 |
| 9779 | TMEM178A | -0.90 | 0.013 | -0.26 | 0.535 |
| 9780 | INCENP | -0.42 | 0.013 | -0.79 | $6.1×10^{-6}$ |
| 9781 | KARS1P2 | 1.18 | 0.013 | 0.71 | 0.201 |
| 9782 | UBQLN4P1 | 0.96 | 0.013 | 2.01 | 0.001 |
| 9783 | ARHGEF10 | -0.48 | 0.013 | -0.86 | $1.7×10^{-5}$ |
| 9784 | WNT16 | -0.97 | 0.013 | -1.36 | $3.5×10^{-6}$ |
| 9785 | ZNF653 | 0.32 | 0.013 | 0.59 | 0.001 |
| 9786 | ENSG00000273783.2 | 1.00 | 0.013 | 0.36 | 0.348 |
| 9787 | ZDHHC5 | -0.17 | 0.013 | -0.14 | 0.071 |
| 9788 | CEP135 | -0.46 | 0.013 | -0.43 | 0.019 |
| 9789 | KCTD20 | -0.37 | 0.014 | -0.51 | 0.003 |
| 9790 | BRPF3-AS1 | 0.96 | 0.014 | 0.96 | 0.041 |
| 9791 | FSCN1P1 | -1.09 | 0.014 | -0.72 | 0.332 |
| 9792 | HTR7P1 | -0.48 | 0.014 | -0.77 | $8.6×10^{-4}$ |
| 9793 | GPATCH11 | 1.01 | 0.014 | 0.01 | 0.942 |
| 9794 | PDE7A | -0.45 | 0.014 | -0.71 | $5.9×10^{-5}$ |
| 9795 | EYA4 | -1.14 | 0.014 | -0.16 | 0.731 |
| 9796 | DUSP11 | -0.22 | 0.014 | -0.28 | 0.007 |
| 9797 | PIWIL2 | 1.05 | 0.014 | 1.04 | 0.035 |

| Rank | Gene identifier | Versus all log2FC | Versus all q value | Versus healthy log2FC | Versus healthy q value |
| --- | --- | --- | --- | --- | --- |
| 9798 | ENSG00000255046.1 | 0.69 | 0.014 | 0.61 | 0.055 |
| 9799 | ENSG00000287757.2 | 1.54 | 0.014 | 1.68 | 0.097 |
| 9800 | ENSG00000252965.1 | 1.34 | 0.014 | 1.57 | 0.091 |
| 9801 | BAK1 | 0.53 | 0.014 | 1.03 | $2.7×10^{-7}$ |
| 9802 | AGAP4 | -0.55 | 0.014 | -0.32 | 0.294 |
| 9803 | ENSG00000259940.2 | 0.83 | 0.014 | 1.64 | 0.002 |
| 9804 | SETD3 | -0.21 | 0.014 | -0.30 | $5.4×10^{-4}$ |
| 9805 | ZBTB14 | 0.47 | 0.014 | 0.21 | 0.127 |
| 9806 | HERC2P11 | 0.87 | 0.014 | 1.00 | 0.209 |
| 9807 | TCOF1 | -0.32 | 0.014 | -0.25 | 0.006 |
| 9808 | ERGIC3 | 0.38 | 0.014 | 0.35 | $2.3×10^{-4}$ |
| 9809 | ENSG00000242798.1 | 1.13 | 0.014 | 1.16 | 0.072 |
| 9810 | ENSG00000278985.1 | 1.19 | 0.014 | 1.24 | 0.071 |
| 9811 | LINC01126 | 1.26 | 0.014 | 3.18 | $9.2×10^{-4}$ |
| 9812 | ZNF138 | -0.75 | 0.014 | -0.78 | 0.004 |
| 9813 | ENSG00000277767.1 | 1.37 | 0.014 | 2.39 | 0.013 |
| 9814 | ATXN2L | -0.27 | 0.014 | -0.03 | 0.735 |
| 9815 | SOCS6P1 | 1.64 | 0.014 | 2.25 | 0.004 |
| 9816 | ENSG00000267279.3 | 0.53 | 0.014 | 0.50 | 0.056 |
| 9817 | TRAPPC6B | -0.26 | 0.014 | -0.22 | 0.036 |
| 9818 | SEC14L4 | 0.72 | 0.014 | 0.37 | 0.126 |
| 9819 | ENSG00000271964.1 | 1.25 | 0.014 | 2.20 | 0.002 |
| 9820 | ENSG00000182162.11 | -1.35 | 0.014 | -0.81 | 0.356 |
| 9821 | ENSG00000261560.1 | 1.32 | 0.014 | 2.59 | 0.001 |
| 9822 | NOTCH2NLC | -0.78 | 0.014 | -0.53 | 0.007 |
| 9823 | GLS | -0.48 | 0.014 | -0.57 | $2.9×10^{-5}$ |
| 9824 | ENSG00000272729.1 | 1.10 | 0.014 | 1.44 | 0.031 |
| 9825 | LHFPL4 | -1.57 | 0.014 | -1.45 | 0.031 |
| 9826 | HOXB2 | 0.56 | 0.014 | 1.07 | $1.4×10^{-4}$ |
| 9827 | RPL3P2 | 1.03 | 0.014 | 0.49 | 0.197 |
| 9828 | ENSG00000213717.3 | 1.35 | 0.014 | 0.94 | 0.277 |
| 9829 | GCFC2 | -0.34 | 0.014 | -0.54 | 0.001 |
| 9830 | ENSG00000260306.1 | 0.93 | 0.014 | 1.55 | $4.8×10^{-4}$ |
| 9831 | ENSG00000256341.1 | 1.39 | 0.014 | 1.50 | 0.081 |
| 9832 | CASP4LP | 0.96 | 0.014 | 1.57 | $5.9×10^{-4}$ |
| 9833 | FOXRED2 | 0.59 | 0.014 | 0.03 | 0.748 |
| 9834 | ENSG00000258634.3 | 0.31 | 0.014 | 0.39 | 0.012 |
| 9835 | HAP1 | 1.33 | 0.014 | 3.01 | $1.9×10^{-4}$ |
| 9836 | SEPTIN7P14 | -0.35 | 0.014 | -0.43 | 0.021 |
| 9837 | BHLHE40 | 0.75 | 0.014 | 1.04 | $3.8×10^{-6}$ |
| 9838 | MCMDC2 | 0.93 | 0.014 | 0.00 | 0.994 |
| 9839 | FLNB-AS1 | 1.23 | 0.014 | 1.39 | 0.156 |
| 9840 | CAMTA1 | 0.18 | 0.014 | 0.21 | 0.043 |
| 9841 | RYK | -0.36 | 0.014 | -0.64 | $3.8×10^{-5}$ |
| 9842 | ZNF12 | -0.24 | 0.014 | -0.13 | 0.365 |
| 9843 | SLC22A23 | -0.48 | 0.014 | -0.57 | 0.012 |
| 9844 | CYP2B7P | -1.41 | 0.014 | -0.55 | 0.585 |
| 9845 | MPP7 | 1.22 | 0.014 | 1.14 | 0.026 |
| 9846 | MAD2L2 | 0.38 | 0.014 | 0.39 | 0.013 |
| 9847 | ENSG00000267261.5 | 1.69 | 0.014 | 1.78 | 0.102 |

| Rank | Gene identifier | Versus all log2FC | Versus all q value | Versus healthy log2FC | Versus healthy q value |
| --- | --- | --- | --- | --- | --- |
| 9848 | FADD | -0.36 | 0.014 | -0.18 | 0.105 |
| 9849 | SYTL4 | -0.66 | 0.014 | -0.52 | 0.006 |
| 9850 | ENSG00000267092.2 | 1.39 | 0.014 | 1.15 | 0.21 |
| 9851 | BZW2 | -0.56 | 0.014 | -0.81 | $2.2×10^{-6}$ |
| 9852 | SPINDOC | 0.29 | 0.014 | 0.37 | $5.2×10^{-4}$ |
| 9853 | LINC01134 | -0.72 | 0.014 | -0.35 | 0.495 |
| 9854 | ZNF214 | -0.45 | 0.014 | -0.69 | 0.001 |
| 9855 | ENSG00000259953.2 | -0.52 | 0.014 | -0.19 | 0.476 |
| 9856 | SGCZ | -1.66 | 0.014 | -1.91 | 0.033 |
| 9857 | DBI | 0.51 | 0.014 | 0.27 | 0.042 |
| 9858 | CHD1-DT | -0.65 | 0.014 | -0.27 | 0.485 |
| 9859 | ENSG00000276337.1 | 1.47 | 0.014 | 1.43 | 0.055 |
| 9860 | ACTN3 | 1.75 | 0.014 | 2.42 | 0.014 |
| 9861 | ENSG00000256566.1 | 1.60 | 0.014 | 3.04 | 0.005 |
| 9862 | ENSG00000236115.1 | 0.95 | 0.014 | 1.07 | 0.229 |
| 9863 | IL7 | -1.39 | 0.014 | -0.83 | 0.012 |
| 9864 | SETD7 | 0.62 | 0.014 | 0.10 | 0.249 |
| 9865 | ENSG00000262456.1 | -1.15 | 0.014 | -1.33 | 0.07 |
| 9866 | STAT5B | -0.30 | 0.014 | -0.21 | 0.032 |
| 9867 | OSBPL2 | -0.21 | 0.014 | -0.28 | 0.005 |
| 9868 | LDHAP7 | -0.30 | 0.014 | -0.43 | 0.001 |
| 9869 | UBE2Z | -0.67 | 0.014 | -0.21 | 0.007 |
| 9870 | MYRF | 1.32 | 0.014 | 1.33 | $8.3×10^{-4}$ |
| 9871 | ENSG00000285082.2 | -1.81 | 0.014 | -1.91 | 0.077 |
| 9872 | NRBF2P6 | -1.72 | 0.014 | -1.90 | 0.017 |
| 9873 | APOLD1 | 1.06 | 0.014 | 1.17 | 0.006 |
| 9874 | ENSG00000280254.1 | 1.16 | 0.014 | 1.99 | $3.6×10^{-4}$ |
| 9875 | LINC01703 | 1.13 | 0.014 | 0.08 | 0.843 |
| 9876 | LARP1B | -0.33 | 0.014 | -0.37 | 0.002 |
| 9877 | ZNF436-AS1 | 0.51 | 0.014 | 0.71 | $4.5×10^{-4}$ |
| 9878 | DYNC2LI1 | 0.43 | 0.014 | 0.04 | 0.806 |
| 9879 | AGL | -0.84 | 0.014 | -0.92 | $3.9×10^{-5}$ |
| 9880 | TMC8 | 1.55 | 0.014 | 1.19 | 0.159 |
| 9881 | HEATR5B | -0.48 | 0.014 | -0.76 | $4.7×10^{-4}$ |
| 9882 | NUDT9P1 | -1.59 | 0.014 | -0.32 | 0.727 |
| 9883 | FEZ1 | 0.62 | 0.014 | -0.09 | 0.335 |
| 9884 | PLCL1 | -0.76 | 0.014 | -0.87 | 0.002 |
| 9885 | ZNF85 | -0.56 | 0.014 | -0.90 | 0.002 |
| 9886 | ABRAXAS1 | -0.81 | 0.014 | -0.74 | $2.2×10^{-5}$ |
| 9887 | TRIM3 | 0.35 | 0.014 | 0.10 | 0.222 |
| 9888 | ENSG00000274654.1 | -1.05 | 0.014 | -0.38 | 0.641 |
| 9889 | LIFR | -0.57 | 0.014 | -0.08 | 0.571 |
| 9890 | TLL2 | 0.98 | 0.015 | 2.16 | 0.005 |
| 9891 | CYP1B1-AS1 | -0.78 | 0.015 | -0.21 | 0.501 |
| 9892 | SUPV3L1 | 0.60 | 0.015 | 0.92 | $1.7×10^{-5}$ |
| 9893 | THORLNC | 1.34 | 0.015 | 0.50 | 0.54 |
| 9894 | SLC16A1 | 0.35 | 0.015 | 0.61 | $1.2×10^{-5}$ |
| 9895 | NMUR1 | 1.49 | 0.015 | 2.20 | 0.002 |
| 9896 | LINC02747 | 1.30 | 0.015 | 1.53 | 0.115 |
| 9897 | PKIG | -0.47 | 0.015 | -0.76 | 0.001 |

| Rank | Gene identifier | Versus all log2FC | Versus all q value | Versus healthy log2FC | Versus healthy q value |
|---|---|---|---|---|---|
| 9898 | GALM | -0.75 | 0.015 | -0.51 | $5.3×10^{-5}$ |
| 9899 | TM2D1 | 0.22 | 0.015 | 0.06 | 0.573 |
| 9900 | PPIAP9 | 1.21 | 0.015 | 1.65 | 0.039 |
| 9901 | TTC33 | -0.25 | 0.015 | -0.55 | $3.4×10^{-4}$ |
| 9902 | ENSG00000251216.2 | 1.04 | 0.015 | 0.63 | 0.477 |
| 9903 | RMND1 | -0.22 | 0.015 | -0.32 | 0.006 |
| 9904 | PDK3 | 0.68 | 0.015 | 0.29 | 0.17 |
| 9905 | ZNF845 | -0.52 | 0.015 | -0.35 | 0.006 |
| 9906 | ENSG00000287337.1 | 1.29 | 0.015 | 1.17 | 0.168 |
| 9907 | MBNL1-AS1 | 0.57 | 0.015 | 0.21 | 0.159 |
| 9908 | SCN8A | -0.46 | 0.015 | -0.78 | $1.3×10^{-4}$ |
| 9909 | IRAK4 | -0.42 | 0.015 | -0.45 | $4.8×10^{-4}$ |
| 9910 | ENSG00000269026.2 | 1.54 | 0.015 | 1.93 | 0.108 |
| 9911 | PLEKHG4 | 0.80 | 0.015 | -0.07 | 0.474 |
| 9912 | ENSG00000272921.1 | -3.17 | 0.015 | -0.95 | 0.395 |
| 9913 | ENSG00000234604.2 | 1.41 | 0.015 | 1.54 | 0.046 |
| 9914 | ENSG00000269985.2 | 1.19 | 0.015 | 1.38 | 0.07 |
| 9915 | UGT3A2 | -2.08 | 0.015 | -0.00 | 0.999 |
| 9916 | SEMA3C | -0.41 | 0.015 | -0.64 | $5.5×10^{-4}$ |
| 9917 | ENSG00000249626.1 | 1.16 | 0.015 | 1.50 | 0.131 |
| 9918 | SCARF2 | 0.43 | 0.015 | 0.20 | 0.047 |
| 9919 | SMIM29 | 0.27 | 0.015 | 0.08 | 0.445 |
| 9920 | ENSG00000247416.5 | 1.31 | 0.015 | 1.74 | 0.012 |
| 9921 | ENSG00000283453.2 | -1.25 | 0.015 | -1.67 | 0.023 |
| 9922 | GPR108 | 0.42 | 0.015 | 0.48 | $3.8×10^{-5}$ |
| 9923 | GPR17 | 1.34 | 0.015 | 1.42 | 0.148 |
| 9924 | PUS1 | 0.45 | 0.015 | 0.77 | 0.001 |
| 9925 | DICER1 | -0.70 | 0.015 | -0.46 | 0.006 |
| 9926 | WDR18 | -0.31 | 0.015 | -0.56 | $3.5×10^{-6}$ |
| 9927 | TNS2 | -0.93 | 0.015 | -1.58 | $2.3×10^{-6}$ |
| 9928 | CACNA1I | -3.40 | 0.015 | -0.19 | 0.846 |
| 9929 | TMSB10 | 0.50 | 0.015 | 0.64 | $2.6×10^{-4}$ |
| 9930 | RPS6 | 0.49 | 0.015 | 0.18 | 0.052 |
| 9931 | ATF6 | -0.31 | 0.015 | -0.25 | 0.012 |
| 9932 | GDF11 | 0.64 | 0.015 | 0.58 | $8.5×10^{-5}$ |
| 9933 | PCNP | -0.17 | 0.015 | -0.25 | 0.002 |
| 9934 | ENSG00000260509.2 | 1.41 | 0.015 | 2.52 | $9.3×10^{-4}$ |
| 9935 | ENSG00000205622.12 | 1.83 | 0.015 | 2.92 | $3.6×10^{-4}$ |
| 9936 | TMEM63B | 0.35 | 0.015 | 0.46 | $7.9×10^{-5}$ |
| 9937 | ENSG00000253102.1 | 0.84 | 0.015 | 0.71 | 0.097 |
| 9938 | GOLGA8H | 1.16 | 0.015 | 1.39 | $1.6×10^{-4}$ |
| 9939 | HSPBP1 | -0.32 | 0.015 | -0.32 | 0.005 |
| 9940 | ENSG00000250129.5 | 1.24 | 0.015 | 1.37 | $2.3×10^{-4}$ |
| 9941 | TXNDC12 | 0.32 | 0.015 | 0.60 | $8.4×10^{-6}$ |
| 9942 | GPAT4 | 0.35 | 0.015 | 0.11 | 0.171 |
| 9943 | ENSG00000228470.1 | -1.27 | 0.015 | -2.15 | 0.015 |
| 9944 | NADK2 | -0.32 | 0.015 | -0.32 | 0.001 |
| 9945 | ZNF687-AS1 | 0.74 | 0.015 | 1.65 | 0.002 |
| 9946 | SCAT8 | 1.29 | 0.015 | 1.71 | 0.022 |
| 9947 | POU2F2 | 0.53 | 0.015 | 0.57 | $1.2×10^{-4}$ |

| Rank | Gene identifier | Versus all log2FC | Versus all q value | Versus healthy log2FC | Versus healthy q value |
| --- | --- | --- | --- | --- | --- |
| 9948 | CUX1 | -0.25 | 0.015 | -0.28 | $6.8×10^{-4}$ |
| 9949 | MAP6D1 | 0.88 | 0.015 | 0.64 | 0.051 |
| 9950 | ETS1 | -0.96 | 0.015 | -0.67 | $1.7×10^{-5}$ |
| 9951 | ENSG00000248964.7 | 1.14 | 0.015 | 0.89 | 0.015 |
| 9952 | ENSG00000280162.1 | 1.60 | 0.015 | 3.59 | $1.9×10^{-6}$ |
| 9953 | ARFGEF1-DT | 1.06 | 0.015 | 1.23 | 0.029 |
| 9954 | ENSG00000256966.6 | 1.88 | 0.015 | 0.78 | 0.5 |
| 9955 | FER1L4 | -1.01 | 0.015 | -0.84 | 0.03 |
| 9956 | MYL9 | 0.50 | 0.015 | 0.17 | 0.169 |
| 9957 | SNAPC2 | 0.24 | 0.015 | 0.26 | 0.095 |
| 9958 | GCK | 1.00 | 0.015 | 0.42 | 0.094 |
| 9959 | TSC22D4 | 0.22 | 0.015 | 0.08 | 0.371 |
| 9960 | RBBP5 | 0.28 | 0.015 | 0.37 | $3.0×10^{-4}$ |
| 9961 | TRMT6 | 0.50 | 0.015 | 0.93 | $8.1×10^{-5}$ |
| 9962 | ENSG00000241357.1 | 1.38 | 0.015 | 2.11 | 0.015 |
| 9963 | LRFN5 | -1.25 | 0.015 | -1.17 | 0.003 |
| 9964 | MST1P2 | 0.86 | 0.015 | 0.84 | 0.028 |
| 9965 | SUPT20HL1 | 1.45 | 0.015 | 1.75 | 0.029 |
| 9966 | EDC4 | 0.22 | 0.015 | 0.02 | 0.806 |
| 9967 | ENSG00000289552.1 | 1.38 | 0.015 | 1.70 | 0.091 |
| 9968 | ENSG00000287879.1 | 1.42 | 0.015 | 2.74 | $2.0×10^{-4}$ |
| 9969 | AP5Z1 | -0.55 | 0.015 | -0.27 | 0.003 |
| 9970 | TEX9 | 0.54 | 0.015 | 0.30 | 0.203 |
| 9971 | CNRIP1 | -0.25 | 0.015 | -0.30 | 0.002 |
| 9972 | MTMR2 | -0.42 | 0.015 | -0.56 | $8.7×10^{-5}$ |
| 9973 | ARV1 | 0.32 | 0.015 | 0.20 | 0.078 |
| 9974 | LINC02803 | -1.23 | 0.015 | -0.88 | 0.249 |
| 9975 | DBNDD2 | 0.76 | 0.015 | 0.33 | 0.028 |
| 9976 | RARS2 | -0.37 | 0.015 | -0.68 | $2.1×10^{-5}$ |
| 9977 | ARHGEF11 | -0.56 | 0.015 | -0.32 | 0.01 |
| 9978 | ZNF330 | 0.50 | 0.015 | 0.75 | $5.3×10^{-6}$ |
| 9979 | SIGLEC15 | 1.25 | 0.015 | 0.03 | 0.916 |
| 9980 | GP6-AS1 | 1.55 | 0.015 | 2.80 | $3.9×10^{-4}$ |
| 9981 | LINC02600 | 1.43 | 0.015 | 1.43 | 0.12 |
| 9982 | POLR2I | 0.31 | 0.015 | 0.14 | 0.31 |
| 9983 | IDNK | 0.34 | 0.015 | 0.47 | 0.012 |
| 9984 | PKD1P2 | -1.48 | 0.015 | 0.49 | 0.637 |
| 9985 | INO80D | -0.51 | 0.015 | -0.19 | 0.25 |
| 9986 | ADCY7 | -0.32 | 0.015 | -0.36 | $4.9×10^{-5}$ |
| 9987 | DEDD2 | 0.46 | 0.015 | 0.71 | $1.1×10^{-4}$ |
| 9988 | RMND5B | 0.50 | 0.015 | 0.08 | 0.375 |
| 9989 | TTN-AS1 | 0.32 | 0.015 | 0.57 | 0.001 |
| 9990 | SLC25A17 | 0.25 | 0.015 | 0.17 | 0.106 |
| 9991 | RPEP4 | 1.50 | 0.016 | 2.22 | 0.006 |
| 9992 | ZNF185 | 0.52 | 0.016 | 0.27 | 0.089 |
| 9993 | RPS26P15 | 1.52 | 0.016 | 0.51 | 0.693 |
| 9994 | ENSG00000288849.1 | -0.39 | 0.016 | -0.35 | 0.087 |
| 9995 | ENSG00000274898.1 | 1.36 | 0.016 | 1.94 | 0.009 |
| 9996 | ZNF451-AS1 | 1.13 | 0.016 | 1.28 | 0.12 |
| 9997 | CDH10 | 1.53 | 0.016 | 0.34 | 0.64 |

| Rank | Gene identifier | Versus all log2FC | Versus all q value | Versus healthy log2FC | Versus healthy q value |
| --- | --- | --- | --- | --- | --- |
| 9998 | SH3RF1 | -0.44 | 0.016 | -0.36 | 0.003 |
| 9999 | MAB21L2 | 1.48 | 0.016 | 2.74 | 0.001 |
| 10000 | OSBPL8 | -0.48 | 0.016 | -0.74 | $6.6×10^{-4}$ |
| 10001 | C3ORF70 | 0.81 | 0.016 | 0.22 | 0.347 |
| 10002 | ENSG00000274949.1 | 1.26 | 0.016 | 1.81 | 0.033 |
| 10003 | ENSG00000251314.2 | -1.37 | 0.016 | -1.14 | 0.217 |
| 10004 | IL34 | -1.28 | 0.016 | -0.20 | 0.786 |
| 10005 | ENSG00000280040.1 | 1.25 | 0.016 | 1.73 | 0.018 |
| 10006 | XXYLT1-AS2 | -1.37 | 0.016 | -0.66 | 0.002 |
| 10007 | SMC4 | -0.51 | 0.016 | -0.97 | $3.6×10^{-7}$ |
| 10008 | LARS1 | -0.43 | 0.016 | -0.49 | $1.0×10^{-5}$ |
| 10009 | KCTD21-AS1 | 0.48 | 0.016 | 0.42 | 0.064 |
| 10010 | PRR34 | 0.97 | 0.016 | 0.24 | 0.603 |
| 10011 | TUBB8 | 1.55 | 0.016 | 1.76 | 0.063 |
| 10012 | LINC00665 | 0.26 | 0.016 | 0.19 | 0.071 |
| 10013 | HNRNPA3P12 | -1.22 | 0.016 | -0.46 | 0.651 |
| 10014 | ZBED3-AS1 | 1.11 | 0.016 | 2.51 | 0.002 |
| 10015 | RABGGTB | 0.40 | 0.016 | 0.49 | $1.7×10^{-5}$ |
| 10016 | MTSS2 | -0.70 | 0.016 | -1.12 | $1.2×10^{-6}$ |
| 10017 | SIAE | 0.32 | 0.016 | 0.20 | 0.024 |
| 10018 | ITPR1 | -1.10 | 0.016 | -0.15 | 0.471 |
| 10019 | BAZ1A-AS1 | 0.33 | 0.016 | 0.40 | 0.052 |
| 10020 | FMOD | 0.52 | 0.016 | 0.63 | 0.049 |
| 10021 | ITGA4 | 0.55 | 0.016 | -0.07 | 0.437 |
| 10022 | MAPK11 | -0.58 | 0.016 | -0.32 | 0.009 |
| 10023 | PRRT4 | 1.64 | 0.016 | 2.80 | $7.5×10^{-4}$ |
| 10024 | ENSG00000226954.1 | -1.73 | 0.016 | -0.85 | 0.212 |
| 10025 | MAP4K5 | -0.61 | 0.016 | -0.61 | $6.1×10^{-5}$ |
| 10026 | GPR83 | 1.34 | 0.016 | 2.94 | $7.9×10^{-5}$ |
| 10027 | ENSG00000289007.1 | 0.53 | 0.016 | 0.79 | 0.003 |
| 10028 | PHF12 | -0.30 | 0.016 | -0.25 | 0.011 |
| 10029 | MORF4 | -1.18 | 0.016 | -1.66 | 0.03 |
| 10030 | ENSG00000286819.2 | 1.24 | 0.016 | 1.43 | 0.101 |
| 10031 | ENSG00000272054.1 | 0.56 | 0.016 | 0.67 | 0.061 |
| 10032 | ZFP36L1 | -0.43 | 0.016 | -0.25 | 0.01 |
| 10033 | LINC02056 | 1.15 | 0.016 | 1.62 | $6.8×10^{-4}$ |
| 10034 | ATP1A1-AS1 | 0.50 | 0.016 | 0.31 | 0.199 |
| 10035 | PYHIN1 | 1.08 | 0.016 | 1.17 | 0.118 |
| 10036 | DDT | 0.22 | 0.016 | 0.17 | 0.198 |
| 10037 | SMARCAL1 | -0.51 | 0.016 | -0.79 | $1.1×10^{-5}$ |
| 10038 | ENSG00000289502.1 | -0.80 | 0.016 | -0.73 | 0.008 |
| 10039 | S100A6 | 0.25 | 0.016 | 0.35 | 0.003 |
| 10040 | ENSG00000273108.1 | 1.19 | 0.016 | 1.80 | 0.031 |
| 10041 | SLC2A1-AS1 | 0.74 | 0.016 | 0.19 | 0.433 |
| 10042 | ENSG00000232310.9 | 1.80 | 0.016 | 3.35 | $1.7×10^{-4}$ |
| 10043 | GNAZ | 0.67 | 0.016 | 0.20 | 0.327 |
| 10044 | RNF220 | -0.33 | 0.016 | -0.10 | 0.229 |
| 10045 | DKK1 | 0.52 | 0.016 | 0.82 | $1.8×10^{-6}$ |
| 10046 | GRAMD2B | -0.45 | 0.016 | -0.55 | $3.4×10^{-4}$ |
| 10047 | ACTG1P20 | 1.12 | 0.016 | 0.78 | 0.099 |

| Rank | Gene identifier | Versus all log2FC | Versus all q value | Versus healthy log2FC | Versus healthy q value |
| --- | --- | --- | --- | --- | --- |
| 10048 | N4BP1 | -1.00 | 0.016 | -0.45 | $1.5×10^{-4}$ |
| 10049 | DNAJC19P5 | -1.48 | 0.016 | -0.95 | 0.353 |
| 10050 | SLCO2A1 | 1.07 | 0.016 | 1.21 | 0.036 |
| 10051 | MRPS27 | -0.34 | 0.016 | -0.70 | $6.1×10^{-6}$ |
| 10052 | BCLAF1 | -0.35 | 0.016 | -0.46 | $7.5×10^{-4}$ |
| 10053 | DDX60 | -1.89 | 0.016 | -1.12 | $2.5×10^{-5}$ |
| 10054 | LINC02785 | 1.39 | 0.016 | 1.37 | 0.17 |
| 10055 | ENSG00000231369.1 | 1.25 | 0.016 | 1.55 | 0.039 |
| 10056 | HUS1B | 1.37 | 0.016 | 2.33 | 0.002 |
| 10057 | ARHGAP30 | 1.98 | 0.016 | 3.49 | 0.001 |
| 10058 | C4ORF36 | 1.05 | 0.016 | 1.55 | 0.046 |
| 10059 | TEX43 | 1.02 | 0.016 | 0.92 | 0.274 |
| 10060 | RHOQ | -0.25 | 0.016 | -0.35 | 0.005 |
| 10061 | LY75 | -1.39 | 0.016 | -0.73 | 0.151 |
| 10062 | PPP1R12B | -0.41 | 0.016 | -0.48 | 0.01 |
| 10063 | TTC8 | -0.35 | 0.016 | -0.60 | 0.002 |
| 10064 | ARHGEF35-AS1 | -0.57 | 0.016 | -0.79 | 0.006 |
| 10065 | RILPL1 | -0.43 | 0.016 | -0.37 | 0.001 |
| 10066 | PYGM | 1.02 | 0.016 | 1.07 | 0.021 |
| 10067 | ZNF420 | -0.31 | 0.016 | -0.45 | 0.01 |
| 10068 | RIT1 | -0.57 | 0.016 | -0.39 | 0.001 |
| 10069 | RHCE | 0.66 | 0.016 | 0.88 | 0.051 |
| 10070 | FRMD5 | -0.54 | 0.016 | -0.71 | $4.3×10^{-4}$ |
| 10071 | DNASE2B | 1.33 | 0.016 | 0.92 | 0.403 |
| 10072 | ZNF687 | 0.36 | 0.016 | 0.54 | $5.9×10^{-5}$ |
| 10073 | ENSG00000273162.1 | 1.10 | 0.016 | 0.72 | 0.27 |
| 10074 | LINC01133 | 0.71 | 0.016 | 0.22 | 0.615 |
| 10075 | ENSG00000276957.1 | 1.36 | 0.016 | 2.27 | 0.004 |
| 10076 | ENSG00000278730.1 | 0.39 | 0.016 | 0.02 | 0.835 |
| 10077 | ENSG00000226853.4 | 1.10 | 0.016 | 0.53 | 0.311 |
| 10078 | B4GALT6 | 0.73 | 0.016 | 0.02 | 0.907 |
| 10079 | CD59 | 0.24 | 0.016 | 0.24 | 0.013 |
| 10080 | TECR | 0.51 | 0.016 | 0.28 | 0.005 |
| 10081 | TMEM145 | 1.13 | 0.016 | 0.93 | 0.1 |
| 10082 | HS1BP3 | 0.33 | 0.016 | 0.03 | 0.732 |
| 10083 | ZNF792 | -0.87 | 0.016 | -0.84 | 0.005 |
| 10084 | RIMS4 | 1.16 | 0.016 | 1.15 | 0.113 |
| 10085 | EGFL8 | 0.59 | 0.016 | 0.81 | 0.002 |
| 10086 | ECE1 | -0.34 | 0.016 | -0.22 | 0.002 |
| 10087 | PRR20G | -1.55 | 0.016 | -0.23 | 0.779 |
| 10088 | ENSG00000283376.1 | 1.52 | 0.016 | 2.31 | 0.007 |
| 10089 | PCDHB15 | 0.85 | 0.016 | 1.18 | 0.021 |
| 10090 | NCAM2 | -0.66 | 0.016 | -0.13 | 0.681 |
| 10091 | ENSG00000213385.3 | 1.50 | 0.016 | 1.68 | 0.11 |
| 10092 | TP63 | -1.91 | 0.016 | -1.06 | 0.001 |
| 10093 | NDUFA1 | 0.27 | 0.016 | 0.62 | $8.4×10^{-5}$ |
| 10094 | NRGN | 0.80 | 0.016 | 0.21 | 0.446 |
| 10095 | RALY-AS1 | 0.42 | 0.016 | 0.39 | 0.291 |
| 10096 | PRELID2 | -0.54 | 0.016 | -0.26 | 0.315 |
| 10097 | ENSG00000226849.1 | 1.40 | 0.016 | 2.31 | 0.011 |

| Rank | Gene identifier | Versus all log2FC | Versus all q value | Versus healthy log2FC | Versus healthy q value |
| --- | --- | --- | --- | --- | --- |
| 10098 | ST8SIA2 | 0.69 | 0.017 | 0.51 | 0.217 |
| 10099 | CXCL1 | -1.55 | 0.017 | 0.18 | 0.595 |
| 10100 | ADIRF-AS1 | 0.84 | 0.017 | 1.30 | $1.9×10^{-6}$ |
| 10101 | TPRN | 0.35 | 0.017 | 0.18 | 0.231 |
| 10102 | ENSG00000229774.1 | 0.96 | 0.017 | 0.82 | 0.289 |
| 10103 | PAK1 | 0.30 | 0.017 | -0.07 | 0.352 |
| 10104 | ENSG00000256364.1 | 1.22 | 0.017 | 1.15 | 0.03 |
| 10105 | LINC01844 | -1.48 | 0.017 | -1.49 | 0.088 |
| 10106 | PIGO | -0.27 | 0.017 | -0.26 | 0.002 |
| 10107 | ANKRD33 | 1.13 | 0.017 | 0.77 | 0.054 |
| 10108 | NLRC3 | 1.28 | 0.017 | 0.79 | 0.352 |
| 10109 | SEPTIN11 | -0.49 | 0.017 | -0.80 | $4.5×10^{-6}$ |
| 10110 | GYG2 | -1.38 | 0.017 | -1.08 | $4.5×10^{-4}$ |
| 10111 | LINC00303 | 1.60 | 0.017 | 3.58 | $8.3×10^{-5}$ |
| 10112 | GPRC5C | 1.58 | 0.017 | 2.11 | 0.007 |
| 10113 | TPI1 | 0.43 | 0.017 | 0.53 | $4.7×10^{-4}$ |
| 10114 | SP140 | -2.91 | 0.017 | 0.52 | 0.62 |
| 10115 | ENSG00000275764.1 | 0.32 | 0.017 | 0.45 | 0.027 |
| 10116 | SFRP4 | 1.09 | 0.017 | 1.94 | 0.004 |
| 10117 | ENSG00000257283.1 | 1.28 | 0.017 | 1.43 | 0.093 |
| 10118 | ADGRE5 | -0.57 | 0.017 | -0.35 | $2.1×10^{-4}$ |
| 10119 | TOR2A | 0.58 | 0.017 | -0.02 | 0.875 |
| 10120 | RDM1 | 1.30 | 0.017 | 1.10 | 0.167 |
| 10121 | CD93 | 2.15 | 0.017 | 2.60 | 0.111 |
| 10122 | ENSG00000271553.1 | -1.22 | 0.017 | -0.60 | 0.527 |
| 10123 | TMEM119 | 0.56 | 0.017 | 0.13 | 0.101 |
| 10124 | TMOD1 | 0.92 | 0.017 | 0.97 | 0.035 |
| 10125 | AGA | 0.24 | 0.017 | 0.19 | 0.101 |
| 10126 | IVNS1ABP | -0.48 | 0.017 | -0.54 | $2.0×10^{-4}$ |
| 10127 | RIPOR2 | -1.73 | 0.017 | -1.41 | $3.8×10^{-4}$ |
| 10128 | FAM20B | 0.35 | 0.017 | 0.09 | 0.227 |
| 10129 | H3C3 | 1.57 | 0.017 | 2.92 | $7.0×10^{-4}$ |
| 10130 | RND2 | 1.00 | 0.017 | 0.78 | $9.3×10^{-4}$ |
| 10131 | ENSG00000254718.6 | 1.37 | 0.017 | 1.15 | 0.199 |
| 10132 | ADORA2B | 0.64 | 0.017 | 0.29 | 0.192 |
| 10133 | ENSG00000185291.12 | -2.78 | 0.017 | -0.25 | 0.806 |
| 10134 | ENSG00000229525.1 | 1.38 | 0.017 | 1.02 | 0.092 |
| 10135 | ENSG00000244998.1 | 1.54 | 0.017 | 1.70 | 0.058 |
| 10136 | D2HGDH | 0.41 | 0.017 | 0.20 | 0.052 |
| 10137 | LINC02086 | 1.73 | 0.017 | 3.38 | $2.9×10^{-5}$ |
| 10138 | LARP1P1 | 1.21 | 0.017 | 0.96 | 0.312 |
| 10139 | SCFD2 | -0.71 | 0.017 | -1.41 | $4.5×10^{-7}$ |
| 10140 | TCEAL9 | 0.38 | 0.017 | 0.41 | $1.5×10^{-4}$ |
| 10141 | ENSG00000268565.1 | -1.25 | 0.017 | -0.89 | 0.302 |
| 10142 | SP110 | -1.83 | 0.017 | -0.83 | $2.0×10^{-5}$ |
| 10143 | API5 | -0.26 | 0.017 | -0.34 | $4.0×10^{-4}$ |
| 10144 | DUSP18 | 0.60 | 0.017 | -0.05 | 0.695 |
| 10145 | LINC00882 | -0.94 | 0.017 | -1.01 | 0.006 |
| 10146 | ITGA5 | -0.50 | 0.017 | -0.25 | $9.7×10^{-5}$ |
| 10147 | ENSG00000276805.2 | -0.38 | 0.017 | -0.31 | 0.113 |

| Rank | Gene identifier | Versus all log2FC | Versus all q value | Versus healthy log2FC | Versus healthy q value |
|---|---|---|---|---|---|
| 10148 | NFYB | -0.36 | 0.017 | -0.05 | 0.732 |
| 10149 | ENSG00000267059.2 | 0.46 | 0.017 | 1.29 | $8.2×10^{-5}$ |
| 10150 | VPS26A | -0.36 | 0.017 | -0.24 | 0.003 |
| 10151 | HM13 | -0.48 | 0.017 | -0.24 | 0.009 |
| 10152 | ENSG00000258682.1 | 1.42 | 0.017 | 2.03 | 0.006 |
| 10153 | ENSG00000285467.1 | 1.67 | 0.017 | 0.41 | 0.697 |
| 10154 | TARS1-DT | 0.68 | 0.017 | 1.00 | 0.009 |
| 10155 | SAMD11 | -1.21 | 0.017 | -0.33 | 0.533 |
| 10156 | ENSG00000288156.1 | 1.72 | 0.017 | 3.61 | $8.4×10^{-6}$ |
| 10157 | ENSG00000287907.1 | -1.75 | 0.017 | 0.14 | 0.82 |
| 10158 | SERAC1 | -0.36 | 0.017 | -0.57 | $6.5×10^{-4}$ |
| 10159 | ATP5MC2 | -0.29 | 0.017 | -0.42 | $2.0×10^{-4}$ |
| 10160 | PPARA | -0.51 | 0.017 | -0.94 | $1.5×10^{-5}$ |
| 10161 | MNT | -0.27 | 0.017 | -0.25 | 0.008 |
| 10162 | RBM17 | -0.20 | 0.017 | -0.10 | 0.269 |
| 10163 | MMS19 | -0.52 | 0.017 | -1.07 | $4.0×10^{-7}$ |
| 10164 | NEB | -0.70 | 0.017 | -0.31 | 0.494 |
| 10165 | RAB33B-AS1 | 0.49 | 0.017 | 0.29 | 0.182 |
| 10166 | ABHD12 | 0.28 | 0.017 | 0.34 | $5.9×10^{-4}$ |
| 10167 | ATF4P2 | 1.48 | 0.017 | 2.40 | 0.013 |
| 10168 | ZNF3 | 0.25 | 0.017 | 0.52 | $7.2×10^{-5}$ |
| 10169 | B4GALT5 | -1.12 | 0.017 | -0.33 | 0.041 |
| 10170 | CRADD | -0.31 | 0.017 | -0.16 | 0.228 |
| 10171 | CREBL2 | 0.46 | 0.017 | -0.02 | 0.854 |
| 10172 | RPS26P6 | 1.72 | 0.017 | 1.41 | 0.221 |
| 10173 | NCR3LG1 | 0.62 | 0.017 | 0.79 | $2.8×10^{-5}$ |
| 10174 | ARHGAP42-AS1 | 1.40 | 0.017 | 1.11 | 0.257 |
| 10175 | GPR107 | -0.24 | 0.017 | -0.29 | 0.002 |
| 10176 | MYH16 | 1.66 | 0.017 | 3.10 | 0.002 |
| 10177 | L3MBTL3 | -0.56 | 0.017 | -0.53 | 0.004 |
| 10178 | SPPL2A | -0.48 | 0.017 | -0.24 | 0.001 |
| 10179 | PNISR | -0.21 | 0.017 | 0.04 | 0.766 |
| 10180 | ENSG00000257027.1 | -0.64 | 0.017 | -0.33 | 0.415 |
| 10181 | ENSG00000272858.1 | 1.32 | 0.017 | 2.56 | 0.002 |
| 10182 | FASLG | 1.55 | 0.017 | 2.30 | 0.033 |
| 10183 | C2ORF72 | -1.63 | 0.017 | -1.42 | 0.095 |
| 10184 | TMEM184C | 0.19 | 0.017 | 0.13 | 0.102 |
| 10185 | GALNT13 | -1.20 | 0.017 | -0.95 | 0.222 |
| 10186 | ENSG00000274501.1 | 0.89 | 0.017 | 1.13 | 0.115 |
| 10187 | EDARADD | -1.98 | 0.017 | -1.31 | 0.207 |
| 10188 | ZNF667-AS1 | 0.40 | 0.017 | 0.22 | 0.07 |
| 10189 | STAT5A | -0.73 | 0.017 | -0.76 | $9.7×10^{-5}$ |
| 10190 | APOC1P1 | 1.32 | 0.017 | 0.72 | 0.511 |
| 10191 | UBE2N | -0.34 | 0.017 | -0.19 | 0.036 |
| 10192 | ENSG00000249275.1 | 1.31 | 0.017 | 2.20 | 0.005 |
| 10193 | PFKM | 0.38 | 0.017 | 0.19 | 0.005 |
| 10194 | TOMM7 | 0.39 | 0.017 | 0.56 | $4.4×10^{-4}$ |
| 10195 | DDX54 | 0.19 | 0.017 | 0.15 | 0.193 |
| 10196 | ATP2C2 | -1.75 | 0.017 | -0.35 | 0.64 |
| 10197 | CAMK4 | -0.47 | 0.017 | -0.74 | $2.7×10^{-4}$ |

| Rank | Gene identifier | Versus all log2FC | Versus all q value | Versus healthy log2FC | Versus healthy q value |
|---|---|---|---|---|---|
| 10198 | ENSG00000267002.4 | 0.38 | 0.017 | 0.91 | $6.1×10^{-6}$ |
| 10199 | ENSG00000280047.1 | 0.47 | 0.017 | 0.39 | 0.071 |
| 10200 | RSC1A1 | -2.12 | 0.017 | -0.68 | 0.69 |
| 10201 | ENSG00000265055.2 | 1.32 | 0.017 | 1.08 | 0.149 |
| 10202 | ENSG00000233085.5 | 1.41 | 0.017 | 1.86 | 0.02 |
| 10203 | ENSG00000267264.1 | 1.20 | 0.017 | 2.06 | 0.01 |
| 10204 | GLIS2 | -0.42 | 0.018 | -0.64 | $6.8×10^{-6}$ |
| 10205 | DLX4 | 1.39 | 0.018 | 1.87 | 0.025 |
| 10206 | PPAT | 0.54 | 0.018 | 0.69 | $7.9×10^{-7}$ |
| 10207 | COX4I1 | 0.18 | 0.018 | 0.13 | 0.125 |
| 10208 | SLC39A7 | 0.32 | 0.018 | 0.22 | 0.072 |
| 10209 | SLC25A33 | 0.75 | 0.018 | 0.86 | $4.6×10^{-4}$ |
| 10210 | ENSG00000257953.1 | 1.26 | 0.018 | 1.00 | 0.311 |
| 10211 | LMO3 | -1.33 | 0.018 | -2.02 | 0.001 |
| 10212 | ALB | -1.37 | 0.018 | -0.37 | 0.708 |
| 10213 | UBE2D3-AS1 | 0.57 | 0.018 | 0.72 | 0.014 |
| 10214 | KLHL42 | 0.32 | 0.018 | 0.56 | $7.0×10^{-7}$ |
| 10215 | DGKH | -0.59 | 0.018 | -0.37 | 0.059 |
| 10216 | HMX3 | 2.05 | 0.018 | 3.40 | $4.1×10^{-4}$ |
| 10217 | HIKESHI | -0.22 | 0.018 | -0.23 | 0.024 |
| 10218 | ENSG00000232063.2 | -0.75 | 0.018 | -0.70 | 0.111 |
| 10219 | ENSG00000255491.3 | 1.44 | 0.018 | 1.85 | 0.023 |
| 10220 | MICB | 0.76 | 0.018 | 1.39 | $2.5×10^{-7}$ |
| 10221 | B3GALT6 | 0.51 | 0.018 | 0.07 | 0.583 |
| 10222 | LINC02389 | 1.22 | 0.018 | 1.39 | 0.099 |
| 10223 | PPIAP42 | 1.50 | 0.018 | 1.23 | 0.302 |
| 10224 | TEAD4 | -0.38 | 0.018 | -0.18 | 0.268 |
| 10225 | GAGE10 | 0.98 | 0.018 | 1.31 | 0.063 |
| 10226 | GNL1 | -0.18 | 0.018 | -0.20 | 0.007 |
| 10227 | TLCD3B | 1.46 | 0.018 | 0.69 | 0.344 |
| 10228 | ATRN | -0.25 | 0.018 | -0.31 | 0.001 |
| 10229 | NKPD1 | 1.32 | 0.018 | 2.19 | 0.025 |
| 10230 | KIF7 | -0.56 | 0.018 | -0.78 | $6.4×10^{-5}$ |
| 10231 | CCNH | -0.67 | 0.018 | -0.51 | $2.5×10^{-4}$ |
| 10232 | ENSG00000288927.1 | 0.96 | 0.018 | 1.36 | 0.021 |
| 10233 | NPM1P39 | -1.14 | 0.018 | -0.63 | 0.381 |
| 10234 | ENSG00000286327.1 | 1.30 | 0.018 | 1.68 | 0.021 |
| 10235 | LY96 | -0.32 | 0.018 | -0.26 | 0.018 |
| 10236 | CTNNBL1 | -1.14 | 0.018 | -0.23 | 0.006 |
| 10237 | C4A | -1.76 | 0.018 | -0.40 | 0.151 |
| 10238 | NKX3-1 | 1.19 | 0.018 | 2.59 | $4.9×10^{-6}$ |
| 10239 | ENSG00000276071.1 | -1.37 | 0.018 | -1.62 | 0.025 |
| 10240 | SSRP1 | 0.26 | 0.018 | 0.11 | 0.192 |
| 10241 | SERINC4 | 1.22 | 0.018 | 1.41 | 0.036 |
| 10242 | MIB1 | -0.43 | 0.018 | -0.76 | $2.0×10^{-4}$ |
| 10243 | NFKBIL1 | -0.45 | 0.018 | -0.60 | $1.9×10^{-5}$ |
| 10244 | CD63-AS1 | -0.41 | 0.018 | -0.52 | 0.006 |
| 10245 | EVPL | 1.28 | 0.018 | 1.76 | 0.047 |
| 10246 | MMP24OS | 0.47 | 0.018 | 0.08 | 0.351 |
| 10247 | PIK3R5 | 1.55 | 0.018 | 2.83 | $7.4×10^{-5}$ |

| Rank | Gene identifier | Versus all log2FC | Versus all q value | Versus healthy log2FC | Versus healthy q value |
| --- | --- | --- | --- | --- | --- |
| 10248 | EXD2 | -0.51 | 0.018 | -0.89 | $5.3×10^{-6}$ |
| 10249 | OXA1L-DT | 1.16 | 0.018 | 1.38 | 0.089 |
| 10250 | AP5M1 | -0.28 | 0.018 | -0.33 | 0.031 |
| 10251 | GJA1 | -0.40 | 0.018 | -0.67 | $3.7×10^{-4}$ |
| 10252 | PSME3 | -0.22 | 0.018 | -0.06 | 0.352 |
| 10253 | ENSG00000285702.1 | -1.21 | 0.018 | -1.59 | 0.009 |
| 10254 | ENSG00000287417.1 | -1.32 | 0.018 | -0.97 | 0.214 |
| 10255 | MZT2A | 0.40 | 0.018 | 0.08 | 0.531 |
| 10256 | DERL2 | 0.20 | 0.018 | 0.23 | 0.011 |
| 10257 | ENSG00000243797.6 | -1.60 | 0.018 | 0.12 | 0.9 |
| 10258 | RPGR | -0.64 | 0.018 | -0.18 | 0.333 |
| 10259 | COL3A1 | -1.26 | 0.018 | -2.04 | $4.3×10^{-6}$ |
| 10260 | ENSG00000278035.1 | 1.48 | 0.018 | 0.88 | 0.251 |
| 10261 | PLGLB2 | -0.88 | 0.018 | -0.28 | 0.546 |
| 10262 | IPPK | -0.58 | 0.018 | -0.05 | 0.731 |
| 10263 | DIS3L | 0.33 | 0.018 | 0.13 | 0.418 |
| 10264 | PRKAG2 | 0.33 | 0.018 | 0.23 | 0.014 |
| 10265 | NEIL3 | -0.69 | 0.018 | -1.22 | $1.7×10^{-4}$ |
| 10266 | ENSG00000289593.1 | 1.49 | 0.018 | 2.03 | 0.006 |
| 10267 | ZFYVE21 | 0.51 | 0.018 | -0.04 | 0.683 |
| 10268 | ENSG00000287229.1 | 1.42 | 0.018 | 2.01 | 0.009 |
| 10269 | RAB34 | 0.44 | 0.018 | 0.04 | 0.658 |
| 10270 | ENSG00000243491.1 | 1.33 | 0.018 | 0.85 | 0.342 |
| 10271 | RN7SL336P | 1.42 | 0.018 | 1.65 | 0.072 |
| 10272 | TOMM40 | 0.53 | 0.018 | 0.75 | $5.3×10^{-4}$ |
| 10273 | LYN | -0.75 | 0.018 | -0.22 | 0.093 |
| 10274 | ENSG00000262879.6 | 0.50 | 0.018 | 0.15 | 0.252 |
| 10275 | MIR302CHG | -1.50 | 0.018 | -0.76 | 0.405 |
| 10276 | AGAP13P | 1.43 | 0.018 | 1.26 | 0.186 |
| 10277 | LINC01828 | 1.68 | 0.018 | 3.99 | $3.2×10^{-5}$ |
| 10278 | DNAJC25 | 0.38 | 0.018 | 0.66 | $6.9×10^{-5}$ |
| 10279 | GPR82 | 1.32 | 0.018 | 2.59 | $7.2×10^{-5}$ |
| 10280 | ENSG00000226239.2 | 1.25 | 0.018 | 1.61 | 0.039 |
| 10281 | ENSG00000287023.1 | -0.78 | 0.018 | -1.00 | $6.3×10^{-4}$ |
| 10282 | CAV1 | -0.49 | 0.018 | -1.10 | $1.6×10^{-7}$ |
| 10283 | TGDS | -0.40 | 0.018 | -0.08 | 0.683 |
| 10284 | RAN | 0.33 | 0.018 | 0.24 | 0.045 |
| 10285 | ELL2 | -0.71 | 0.018 | -0.33 | 0.021 |
| 10286 | LINC01181 | -2.23 | 0.018 | 0.35 | 0.591 |
| 10287 | RBM7 | -0.34 | 0.018 | -0.12 | 0.345 |
| 10288 | ENSG00000254186.3 | 1.37 | 0.018 | 2.74 | $3.4×10^{-4}$ |
| 10289 | SUV39H1 | 0.38 | 0.018 | 0.11 | 0.486 |
| 10290 | FCN3 | 1.27 | 0.018 | 1.70 | 0.047 |
| 10291 | DDX42 | -0.37 | 0.018 | -0.47 | $3.7×10^{-4}$ |
| 10292 | CCNT2 | -0.47 | 0.018 | -0.09 | 0.472 |
| 10293 | ERBB4 | -1.25 | 0.018 | -1.12 | 0.132 |
| 10294 | GTF2B | -0.55 | 0.018 | -0.11 | 0.345 |
| 10295 | PAFAH1B3 | 0.45 | 0.018 | 0.22 | 0.082 |
| 10296 | ZNF674-AS1 | 0.77 | 0.018 | 1.43 | $1.3×10^{-4}$ |
| 10297 | ENSG00000253875.2 | -1.34 | 0.018 | -1.91 | 0.044 |

| Rank | Gene identifier | Versus all log2FC | Versus all q value | Versus healthy log2FC | Versus healthy q value |
| --- | --- | --- | --- | --- | --- |
| 10298 | TRAPPC9 | -0.71 | 0.018 | -1.24 | $3.8×10^{-6}$ |
| 10299 | ENSG00000286147.1 | -0.99 | 0.018 | -0.36 | 0.276 |
| 10300 | C1ORF174 | 0.24 | 0.019 | 0.14 | 0.415 |
| 10301 | FOXP1 | -0.61 | 0.019 | -0.44 | 0.002 |
| 10302 | RPS2 | 0.35 | 0.019 | 0.04 | 0.7 |
| 10303 | CDH18 | -1.75 | 0.019 | -2.68 | $5.1×10^{-5}$ |
| 10304 | TNF | -2.43 | 0.019 | -0.10 | 0.902 |
| 10305 | HNRNPAB | 0.36 | 0.019 | 0.33 | 0.002 |
| 10306 | GLTP | 0.25 | 0.019 | -0.05 | 0.551 |
| 10307 | ENSG00000242791.2 | 1.21 | 0.019 | 1.11 | 0.217 |
| 10308 | COX8C | 1.40 | 0.019 | 2.15 | 0.012 |
| 10309 | ENSG00000255062.2 | 0.90 | 0.019 | 1.18 | 0.081 |
| 10310 | KLC2-AS2 | 0.98 | 0.019 | 1.06 | 0.092 |
| 10311 | RPLP2 | 0.27 | 0.019 | 0.31 | 0.046 |
| 10312 | HPD | 1.36 | 0.019 | 0.34 | 0.307 |
| 10313 | CEP41 | 0.39 | 0.019 | 0.08 | 0.406 |
| 10314 | ENSG00000236754.5 | 1.41 | 0.019 | 2.51 | 0.001 |
| 10315 | CCDC144B | -0.51 | 0.019 | -0.55 | 0.088 |
| 10316 | PI4KB | -0.23 | 0.019 | -0.30 | $2.1×10^{-4}$ |
| 10317 | CA8 | -1.39 | 0.019 | -0.77 | 0.196 |
| 10318 | ENSG00000272836.1 | -1.55 | 0.019 | -1.10 | 0.255 |
| 10319 | MT-ND6 | 0.63 | 0.019 | 1.10 | 0.002 |
| 10320 | UHRF1BP1 | -1.27 | 0.019 | -0.65 | $5.2×10^{-4}$ |
| 10321 | ZNRD2 | 0.25 | 0.019 | 0.28 | 0.082 |
| 10322 | NPEPL1 | 0.51 | 0.019 | 0.33 | $1.4×10^{-4}$ |
| 10323 | NAIPP3 | -1.63 | 0.019 | -1.53 | 0.172 |
| 10324 | DHCR24-DT | 1.52 | 0.019 | 2.66 | 0.001 |
| 10325 | ENSG00000279317.3 | 1.36 | 0.019 | 2.44 | $2.2×10^{-4}$ |
| 10326 | ENSG00000260052.1 | 1.39 | 0.019 | 2.52 | 0.003 |
| 10327 | ENSG00000285802.1 | 1.65 | 0.019 | 2.90 | $7.5×10^{-4}$ |
| 10328 | ARRDC4 | 1.15 | 0.019 | 0.55 | $9.5×10^{-4}$ |
| 10329 | HTT-AS | 1.34 | 0.019 | 1.84 | 0.023 |
| 10330 | RPS3AP6 | 1.19 | 0.019 | 0.65 | 0.255 |
| 10331 | DDTL | 0.83 | 0.019 | 0.95 | 0.062 |
| 10332 | ENSG00000270076.1 | 1.34 | 0.019 | 2.02 | 0.01 |
| 10333 | GSTM2 | 0.50 | 0.019 | 0.19 | 0.049 |
| 10334 | ZNF880 | -0.22 | 0.019 | -0.16 | 0.162 |
| 10335 | C15ORF39 | 0.30 | 0.019 | 0.29 | 0.012 |
| 10336 | ENSG00000266953.6 | 1.52 | 0.019 | 1.82 | 0.045 |
| 10337 | LTV1 | 0.41 | 0.019 | 0.74 | $1.7×10^{-5}$ |
| 10338 | SMARCC2 | -0.48 | 0.019 | -0.60 | $7.0×10^{-5}$ |
| 10339 | AKR1C1 | -0.58 | 0.019 | -0.39 | 0.001 |
| 10340 | ZNF648 | -0.89 | 0.019 | -0.73 | 0.043 |
| 10341 | MRPL39 | -0.22 | 0.019 | -0.38 | $7.0×10^{-4}$ |
| 10342 | SNHG29 | 0.60 | 0.019 | 0.29 | 0.003 |
| 10343 | ENSG00000278784.1 | 0.45 | 0.019 | 0.78 | 0.007 |
| 10344 | NDUFC2-KCTD14 | 0.87 | 0.019 | 0.83 | 0.042 |
| 10345 | MND1 | -1.06 | 0.019 | -1.11 | 0.002 |
| 10346 | GEMIN8P4 | 1.38 | 0.019 | 1.57 | 0.102 |
| 10347 | RERGL | -1.56 | 0.019 | -0.11 | 0.913 |

| Rank | Gene identifier | Versus all log2FC | Versus all q value | Versus healthy log2FC | Versus healthy q value |
| --- | --- | --- | --- | --- | --- |
| 10348 | SLITRK4 | -0.60 | 0.019 | -0.70 | 0.063 |
| 10349 | FCAR | 1.25 | 0.019 | 1.64 | 0.066 |
| 10350 | C12ORF57 | 0.35 | 0.019 | 0.26 | 0.146 |
| 10351 | ENSG00000255639.3 | -0.58 | 0.019 | -0.22 | 0.253 |
| 10352 | POPDC3 | 0.44 | 0.019 | 0.03 | 0.806 |
| 10353 | STARD9 | -0.45 | 0.019 | -0.59 | 0.002 |
| 10354 | EEF1B2 | 0.49 | 0.019 | 0.10 | 0.428 |
| 10355 | ENSG00000229334.1 | -0.62 | 0.019 | -0.53 | 0.154 |
| 10356 | ENSG00000288545.1 | 1.26 | 0.019 | 1.33 | 0.056 |
| 10357 | DR1 | 0.32 | 0.019 | 0.26 | 0.005 |
| 10358 | ARHGAP33 | 0.54 | 0.019 | 0.09 | 0.523 |
| 10359 | EFL1P1 | -1.85 | 0.019 | -1.04 | 0.312 |
| 10360 | EXOC3L2 | 1.10 | 0.019 | 2.22 | 0.001 |
| 10361 | LRP8 | 0.41 | 0.019 | 0.09 | 0.405 |
| 10362 | ENSG00000277566.1 | 1.28 | 0.019 | 1.38 | 0.089 |
| 10363 | NPIPB1P | -1.27 | 0.019 | -1.22 | 0.122 |
| 10364 | ENSG00000271725.1 | 1.47 | 0.019 | 1.76 | 0.08 |
| 10365 | TTC37 | -0.30 | 0.019 | -0.54 | $6.2×10^{-6}$ |
| 10366 | NFKBIA | -1.47 | 0.019 | -0.26 | 0.026 |
| 10367 | EEF2K | -0.64 | 0.019 | -1.17 | $2.0×10^{-5}$ |
| 10368 | SPSB3 | 0.37 | 0.019 | 0.21 | 0.035 |
| 10369 | KCNG3 | -1.34 | 0.019 | -0.01 | 0.991 |
| 10370 | ENSG00000241728.5 | 1.69 | 0.019 | 2.04 | 0.064 |
| 10371 | ENSG00000288894.1 | 2.46 | 0.019 | -0.07 | 0.982 |
| 10372 | EDRF1-DT | 0.83 | 0.019 | 0.02 | 0.951 |
| 10373 | PPIAP8 | 1.05 | 0.019 | 0.69 | 0.451 |
| 10374 | BRAT1 | 0.29 | 0.019 | 0.09 | 0.412 |
| 10375 | C3ORF35 | -0.81 | 0.019 | -0.66 | 0.16 |
| 10376 | HYDIN2 | -0.88 | 0.019 | -0.32 | 0.626 |
| 10377 | ENSG00000271933.1 | 1.50 | 0.019 | 2.52 | $5.2×10^{-4}$ |
| 10378 | PSMA3 | -0.56 | 0.019 | -0.37 | $7.6×10^{-4}$ |
| 10379 | NEGR1 | -0.36 | 0.019 | -0.44 | $4.0×10^{-4}$ |
| 10380 | EFCAB13-DT | 1.39 | 0.019 | 2.12 | 0.005 |
| 10381 | ENSG00000287742.1 | 1.30 | 0.019 | 1.79 | 0.03 |
| 10382 | ENSG00000256894.1 | 1.23 | 0.019 | 0.76 | 0.01 |
| 10383 | PCDHB2 | 0.49 | 0.019 | 0.49 | 0.111 |
| 10384 | UTP3 | 0.52 | 0.019 | 0.85 | $1.7×10^{-6}$ |
| 10385 | RBMS3-AS3 | 0.75 | 0.019 | 1.41 | 0.002 |
| 10386 | EFTUD2 | -0.25 | 0.019 | -0.04 | 0.632 |
| 10387 | TMEM14C | 0.21 | 0.019 | 0.01 | 0.892 |
| 10388 | ABCC1 | -0.53 | 0.019 | -0.08 | 0.367 |
| 10389 | ENSG00000276980.1 | -2.07 | 0.019 | -1.27 | 0.142 |
| 10390 | GLCCI1 | -0.80 | 0.019 | -0.13 | 0.473 |
| 10391 | ENSG00000235236.1 | 1.27 | 0.019 | 1.28 | 0.061 |
| 10392 | MXRA5Y | -1.01 | 0.02 | -1.44 | 0.003 |
| 10393 | EPHB4 | -0.82 | 0.02 | -1.61 | $3.0×10^{-7}$ |
| 10394 | LINC02576 | 1.45 | 0.02 | 1.69 | 0.094 |
| 10395 | ENSG00000255202.1 | 1.22 | 0.02 | 1.04 | 0.104 |
| 10396 | LIN7C | -0.30 | 0.02 | -0.16 | 0.117 |
| 10397 | ENSG00000287402.1 | 1.25 | 0.02 | 2.46 | $5.4×10^{-4}$ |

| Rank | Gene identifier | Versus all log2FC | Versus all q value | Versus healthy log2FC | Versus healthy q value |
| --- | --- | --- | --- | --- | --- |
| 10398 | CALHM2 | 0.60 | 0.02 | 0.19 | 0.025 |
| 10399 | CR2 | -1.25 | 0.02 | -0.94 | 0.139 |
| 10400 | MMP7 | 0.91 | 0.02 | 1.11 | 0.021 |
| 10401 | CDC37L1-DT | 1.11 | 0.02 | 2.47 | 0.002 |
| 10402 | ALKBH3 | -0.21 | 0.02 | -0.33 | 0.001 |
| 10403 | C21ORF62-AS1 | -0.53 | 0.02 | -0.70 | 0.027 |
| 10404 | NDFIP1 | -0.33 | 0.02 | -0.34 | $8.1×10^{-4}$ |
| 10405 | ENSG00000289631.1 | 1.29 | 0.02 | 1.67 | 0.031 |
| 10406 | SELENOK | 0.45 | 0.02 | 0.79 | $3.7×10^{-5}$ |
| 10407 | NRIP3 | 0.62 | 0.02 | 0.90 | $2.4×10^{-6}$ |
| 10408 | ENSG00000261145.1 | 0.86 | 0.02 | 0.97 | 0.261 |
| 10409 | ENSG00000286132.1 | -0.57 | 0.02 | -0.55 | 0.163 |
| 10410 | DOCK8-AS1 | 1.06 | 0.02 | 2.45 | $4.7×10^{-4}$ |
| 10411 | FAM85B | -1.21 | 0.02 | -1.44 | 0.011 |
| 10412 | GARRE1 | -0.28 | 0.02 | -0.08 | 0.587 |
| 10413 | PATZ1 | -0.74 | 0.02 | -0.66 | $6.1×10^{-4}$ |
| 10414 | STEEP1 | -0.25 | 0.02 | -0.21 | 0.021 |
| 10415 | H2BC18 | 1.08 | 0.02 | 1.81 | $3.1×10^{-4}$ |
| 10416 | PI4KAP2 | 0.41 | 0.02 | 0.37 | $9.4×10^{-4}$ |
| 10417 | DEPDC1B | -0.64 | 0.02 | -1.07 | $1.8×10^{-4}$ |
| 10418 | ENSG00000215835.2 | -1.09 | 0.02 | -0.75 | 0.359 |
| 10419 | SLC5A11 | -1.29 | 0.02 | -1.11 | 0.299 |
| 10420 | LDHB | 0.30 | 0.02 | 0.04 | 0.593 |
| 10421 | ENSG00000283294.1 | 1.23 | 0.02 | 1.95 | 0.008 |
| 10422 | ENSG00000260908.1 | 1.36 | 0.02 | 2.41 | 0.001 |
| 10423 | ZNF184 | 0.35 | 0.02 | 0.07 | 0.684 |
| 10424 | ENSG00000235852.1 | -1.30 | 0.02 | -0.74 | 0.126 |
| 10425 | PDE6H | -1.54 | 0.02 | -0.31 | 0.605 |
| 10426 | ZFYVE28 | -0.55 | 0.02 | -0.86 | $1.0×10^{-4}$ |
| 10427 | VPS33B | -0.26 | 0.02 | -0.22 | 0.036 |
| 10428 | ENSG00000287654.1 | 1.46 | 0.02 | 2.16 | 0.022 |
| 10429 | AUP1 | 0.34 | 0.02 | 0.51 | $2.7×10^{-4}$ |
| 10430 | ENSG00000272144.1 | -1.80 | 0.02 | -1.12 | 0.113 |
| 10431 | ENSG00000270412.1 | 1.22 | 0.02 | 1.97 | 0.008 |
| 10432 | RBM12B-AS1 | 1.25 | 0.02 | 1.43 | 0.11 |
| 10433 | KRTAP4-2 | 2.37 | 0.02 | 3.76 | $4.2×10^{-5}$ |
| 10434 | COPG2 | -0.40 | 0.02 | -0.77 | $7.1×10^{-6}$ |
| 10435 | COMTD1 | 0.48 | 0.02 | 0.03 | 0.841 |
| 10436 | CPNE1 | -0.21 | 0.02 | -0.23 | 0.027 |
| 10437 | C12ORF60 | 0.77 | 0.02 | 1.14 | $4.9×10^{-4}$ |
| 10438 | ENSG00000272914.1 | -1.14 | 0.02 | -0.80 | 0.28 |
| 10439 | MSANTD3-TMEFF1 | -0.48 | 0.02 | -0.68 | $2.7×10^{-4}$ |
| 10440 | KIFAP3 | -0.45 | 0.02 | -0.65 | $1.7×10^{-4}$ |
| 10441 | LINC01422 | -1.18 | 0.02 | -1.23 | 0.172 |
| 10442 | ENSG00000287982.1 | 1.32 | 0.02 | 1.52 | 0.067 |
| 10443 | ENSG00000289436.1 | -1.36 | 0.02 | -1.14 | 0.199 |
| 10444 | AGAP6 | 0.34 | 0.02 | 0.72 | $1.4×10^{-4}$ |
| 10445 | CREB3L3 | 1.31 | 0.02 | 1.76 | 0.023 |
| 10446 | ISL2 | 1.35 | 0.02 | 3.10 | $2.3×10^{-4}$ |
| 10447 | IRX6 | 1.10 | 0.02 | 0.73 | 0.083 |

| Rank | Gene identifier | Versus all log2FC | Versus all q value | Versus healthy log2FC | Versus healthy q value |
|---|---|---|---|---|---|
| 10448 | HLF | 1.57 | 0.02 | 1.54 | 0.004 |
| 10449 | ERGIC1 | 0.23 | 0.02 | 0.15 | 0.003 |
| 10450 | ZNF311 | 0.81 | 0.02 | 1.16 | $2.6×10^{-4}$ |
| 10451 | C2ORF92 | 0.65 | 0.02 | 0.67 | 0.009 |
| 10452 | ENSG00000261123.1 | -1.25 | 0.02 | -1.26 | 0.049 |
| 10453 | CDK9 | 0.15 | 0.02 | 0.17 | 0.026 |
| 10454 | SNX15 | 0.38 | 0.02 | 0.11 | 0.376 |
| 10455 | IGSF11 | -1.41 | 0.02 | -0.14 | 0.881 |
| 10456 | SPRING1 | 0.82 | 0.02 | 0.80 | $2.4×10^{-6}$ |
| 10457 | PDK4 | 0.89 | 0.02 | 1.89 | $2.7×10^{-4}$ |
| 10458 | ENSG00000248927.1 | -1.05 | 0.02 | -1.50 | $7.6×10^{-4}$ |
| 10459 | ENSG00000260805.2 | 1.06 | 0.02 | 1.35 | $1.7×10^{-4}$ |
| 10460 | C10ORF105 | -1.40 | 0.02 | -1.93 | $8.9×10^{-5}$ |
| 10461 | ZNF444 | 0.25 | 0.02 | 0.11 | 0.351 |
| 10462 | ENSG00000248503.3 | 0.94 | 0.02 | 1.33 | 0.005 |
| 10463 | MLH1 | -0.33 | 0.02 | -0.69 | $1.0×10^{-5}$ |
| 10464 | FOXO6-AS1 | 1.24 | 0.02 | 1.64 | 0.004 |
| 10465 | OR7E14P | -1.16 | 0.02 | -0.39 | 0.573 |
| 10466 | ZNF627 | -0.32 | 0.02 | -0.10 | 0.424 |
| 10467 | CRELD2 | 0.34 | 0.02 | 0.34 | 0.002 |
| 10468 | ZNF205 | 0.45 | 0.02 | 0.12 | 0.341 |
| 10469 | ENSG00000258768.2 | 0.75 | 0.02 | -0.02 | 0.943 |
| 10470 | FAM25A | 1.11 | 0.02 | 1.22 | 0.137 |
| 10471 | ULK4 | -0.32 | 0.02 | -0.43 | 0.047 |
| 10472 | FUT10 | -0.48 | 0.02 | -0.84 | $1.8×10^{-4}$ |
| 10473 | ENSG00000272416.1 | -1.19 | 0.02 | -1.37 | 0.146 |
| 10474 | ENSG00000289578.1 | 1.56 | 0.02 | 2.68 | 0.002 |
| 10475 | ENSG00000279838.1 | 1.24 | 0.02 | 1.37 | 0.092 |
| 10476 | CENPK | -0.56 | 0.021 | -1.03 | $6.8×10^{-5}$ |
| 10477 | INSRR | 1.08 | 0.021 | 1.61 | 0.012 |
| 10478 | ENSG00000215068.9 | -1.40 | 0.021 | -0.58 | 0.024 |
| 10479 | RABGGTA | 0.49 | 0.021 | 0.56 | $4.6×10^{-5}$ |
| 10480 | PDE2A-AS2 | 1.56 | 0.021 | 2.64 | 0.006 |
| 10481 | MORN5 | 1.00 | 0.021 | 1.00 | 0.235 |
| 10482 | RTEL1 | -0.30 | 0.021 | -0.46 | $5.7×10^{-4}$ |
| 10483 | ZCCHC18 | 1.13 | 0.021 | 1.97 | 0.019 |
| 10484 | ENSG00000279117.1 | 2.66 | 0.021 | -0.42 | 0.869 |
| 10485 | ENSG00000271344.1 | -0.99 | 0.021 | -0.21 | 0.826 |
| 10486 | SYT3 | 1.39 | 0.021 | 1.34 | 0.154 |
| 10487 | ENSG00000272667.1 | 0.70 | 0.021 | 0.44 | 0.048 |
| 10488 | PKD1P1 | -0.40 | 0.021 | 0.03 | 0.801 |
| 10489 | ENSG00000272791.1 | 1.30 | 0.021 | 0.78 | 0.209 |
| 10490 | PPIL4 | -0.35 | 0.021 | -0.29 | 0.002 |
| 10491 | TNFRSF13C | 1.37 | 0.021 | 3.02 | $5.5×10^{-4}$ |
| 10492 | SOD2 | -1.52 | 0.021 | 0.04 | 0.895 |
| 10493 | COX6C | 0.25 | 0.021 | 0.34 | 0.004 |
| 10494 | ZFP90 | -0.43 | 0.021 | -0.77 | $2.8×10^{-5}$ |
| 10495 | BMS1P2 | -1.10 | 0.021 | -0.94 | 0.109 |
| 10496 | DNAJC25-GNG10 | 0.30 | 0.021 | 0.36 | 0.031 |
| 10497 | TSPEAR-AS2 | 1.07 | 0.021 | 1.88 | 0.002 |

| Rank | Gene identifier | Versus all log2FC | Versus all q value | Versus healthy log2FC | Versus healthy q value |
| --- | --- | --- | --- | --- | --- |
| 10498 | ENSG00000272763.1 | -2.02 | 0.021 | -0.46 | 0.5 |
| 10499 | ENSG00000244137.1 | -1.54 | 0.021 | -0.77 | 0.425 |
| 10500 | ENSG00000282885.2 | 0.76 | 0.021 | 0.40 | 0.253 |
| 10501 | PATL2 | -1.39 | 0.021 | -0.12 | 0.769 |
| 10502 | RPS10-NUDT3 | -0.36 | 0.021 | -0.13 | 0.445 |
| 10503 | ENSG00000277758.6 | -1.53 | 0.021 | 0.08 | 0.949 |
| 10504 | ENSG00000250748.6 | -0.91 | 0.021 | -0.50 | 0.217 |
| 10505 | RAD21L1 | 1.34 | 0.021 | 1.30 | 0.156 |
| 10506 | RAI14 | -0.47 | 0.021 | -0.11 | 0.256 |
| 10507 | ENSG00000237614.3 | 1.37 | 0.021 | 1.20 | 0.165 |
| 10508 | SPA17 | 0.25 | 0.021 | 0.30 | 0.032 |
| 10509 | ENSG00000287928.1 | -1.20 | 0.021 | -1.26 | 0.136 |
| 10510 | ENSG00000244380.1 | 1.16 | 0.021 | 1.48 | 0.116 |
| 10511 | MMP17 | -0.37 | 0.021 | -0.51 | 0.001 |
| 10512 | TMEM178B | -1.36 | 0.021 | -2.27 | 0.006 |
| 10513 | CDA | 0.69 | 0.021 | 0.77 | $9.8×10^{-4}$ |
| 10514 | ENSG00000260100.1 | 1.18 | 0.021 | 1.01 | 0.196 |
| 10515 | ENSG00000258210.1 | 1.46 | 0.021 | 2.58 | 0.015 |
| 10516 | RDH14 | 0.55 | 0.021 | 0.67 | $1.3×10^{-5}$ |
| 10517 | C9ORF153 | 1.34 | 0.021 | 1.38 | 0.101 |
| 10518 | TCTN1 | 0.30 | 0.021 | 0.12 | 0.174 |
| 10519 | ENSG00000285329.1 | -1.20 | 0.021 | -1.14 | 0.248 |
| 10520 | VOPP1 | 0.17 | 0.021 | 0.05 | 0.509 |
| 10521 | GSPT1 | -0.32 | 0.021 | -0.40 | $3.4×10^{-5}$ |
| 10522 | RAP2B | 0.30 | 0.021 | -0.01 | 0.964 |
| 10523 | ENSG00000282278.1 | -2.08 | 0.021 | -1.91 | 0.098 |
| 10524 | ZCRB1 | -0.31 | 0.021 | -0.64 | $5.1×10^{-6}$ |
| 10525 | VPS39 | 0.23 | 0.021 | 0.21 | 0.004 |
| 10526 | ZNF736 | -0.62 | 0.021 | -0.72 | 0.001 |
| 10527 | PLEKHD1 | -1.55 | 0.021 | -1.02 | 0.281 |
| 10528 | CCDC187 | 1.45 | 0.021 | 1.62 | 0.119 |
| 10529 | ENSG00000254461.1 | 1.23 | 0.021 | 0.40 | 0.668 |
| 10530 | CFAP58-DT | 1.44 | 0.021 | 4.41 | $5.4×10^{-5}$ |
| 10531 | ENSG00000273264.1 | 1.27 | 0.021 | 1.36 | 0.118 |
| 10532 | EIF2B2 | 0.27 | 0.021 | 0.31 | 0.023 |
| 10533 | ENSG00000246792.3 | 1.35 | 0.021 | 1.00 | 0.229 |
| 10534 | PRSS35 | 1.02 | 0.021 | 0.58 | 0.042 |
| 10535 | ENSG00000244675.2 | 1.62 | 0.021 | 1.92 | 0.019 |
| 10536 | NKAIN3 | -1.11 | 0.021 | -0.18 | 0.837 |
| 10537 | LINC01563 | 1.07 | 0.021 | 1.04 | 0.059 |
| 10538 | ENSG00000201217.1 | -1.37 | 0.021 | -0.39 | 0.665 |
| 10539 | ENSG00000273192.1 | -0.93 | 0.021 | -0.76 | 0.301 |
| 10540 | ARFGAP1 | 0.23 | 0.021 | 0.33 | 0.002 |
| 10541 | SAP30L-AS1 | 0.64 | 0.021 | 1.22 | 0.004 |
| 10542 | SKP2 | -0.57 | 0.021 | -0.94 | $3.5×10^{-5}$ |
| 10543 | RADX | 0.66 | 0.021 | 0.13 | 0.506 |
| 10544 | PNPT1 | -1.82 | 0.021 | -0.37 | 0.011 |
| 10545 | ENSG00000232328.3 | 1.60 | 0.021 | 2.93 | $2.6×10^{-4}$ |
| 10546 | EPHX4 | 1.27 | 0.021 | 0.54 | 0.388 |
| 10547 | GJA4 | -3.46 | 0.021 | -0.11 | 0.887 |

| Rank | Gene identifier | Versus all log2FC | Versus all q value | Versus healthy log2FC | Versus healthy q value |
| --- | --- | --- | --- | --- | --- |
| 10548 | PPP1R35-AS1 | 1.16 | 0.021 | 1.34 | 0.08 |
| 10549 | ENSG00000286931.2 | -0.76 | 0.021 | -0.84 | 0.082 |
| 10550 | YEATS4 | -0.34 | 0.021 | -0.65 | $1.6×10^{-4}$ |
| 10551 | ZNF175 | -0.34 | 0.021 | -0.15 | 0.237 |
| 10552 | DCAF12L2 | 1.28 | 0.021 | 2.17 | 0.005 |
| 10553 | PXK | -0.70 | 0.021 | -1.33 | $1.6×10^{-5}$ |
| 10554 | TP53TG3D | 1.30 | 0.021 | 1.60 | 0.057 |
| 10555 | RPS6KL1 | 0.79 | 0.021 | 1.16 | $7.1×10^{-4}$ |
| 10556 | TRAFD1 | -0.87 | 0.021 | -0.33 | 0.013 |
| 10557 | PDCD5 | 0.25 | 0.021 | 0.40 | $6.9×10^{-4}$ |
| 10558 | LRP4-AS1 | 0.73 | 0.021 | 0.46 | 0.348 |
| 10559 | GOT1 | 0.91 | 0.021 | 1.06 | $3.6×10^{-5}$ |
| 10560 | SRD5A3-AS1 | 1.06 | 0.021 | 2.29 | 0.002 |
| 10561 | ZNF730 | -1.11 | 0.021 | -1.53 | 0.025 |
| 10562 | CACNA1B | -1.56 | 0.021 | -1.31 | 0.047 |
| 10563 | ENSG00000256973.1 | -1.30 | 0.021 | -0.53 | 0.613 |
| 10564 | GSEC | 0.57 | 0.021 | 0.46 | 0.016 |
| 10565 | LMO4 | -0.88 | 0.021 | 0.16 | 0.168 |
| 10566 | ENSG00000213144.2 | 1.15 | 0.021 | 1.73 | 0.002 |
| 10567 | JMJD7 | 0.46 | 0.021 | 0.22 | 0.207 |
| 10568 | KCNA1 | -2.33 | 0.021 | -0.34 | 0.769 |
| 10569 | C6ORF136 | 0.41 | 0.022 | -0.06 | 0.694 |
| 10570 | FAM204A | -0.19 | 0.022 | -0.26 | 0.003 |
| 10571 | ENSG00000254477.2 | -0.94 | 0.022 | -0.96 | 0.058 |
| 10572 | C2CD4C | -1.29 | 0.022 | -1.18 | $3.6×10^{-4}$ |
| 10573 | ENSG00000238390.1 | 1.40 | 0.022 | 1.50 | 0.077 |
| 10574 | HNRNPA1P16 | -1.27 | 0.022 | -1.42 | 0.018 |
| 10575 | UBE2O | -0.25 | 0.022 | -0.02 | 0.803 |
| 10576 | HNF1A-AS1 | 1.38 | 0.022 | 2.14 | 0.005 |
| 10577 | METTL26 | 0.29 | 0.022 | 0.07 | 0.528 |
| 10578 | EXOC5 | -0.33 | 0.022 | -0.68 | $2.5×10^{-5}$ |
| 10579 | ENSG00000228793.3 | -1.40 | 0.022 | -0.43 | 0.244 |
| 10580 | MTRFR | 0.21 | 0.022 | 0.31 | 0.008 |
| 10581 | ATP6V1E1 | 0.32 | 0.022 | 0.49 | $1.6×10^{-4}$ |
| 10582 | DDX5 | -0.46 | 0.022 | -0.03 | 0.79 |
| 10583 | ENSG00000232884.10 | -1.53 | 0.022 | -0.27 | 0.753 |
| 10584 | ENSG00000241556.1 | 0.91 | 0.022 | 1.31 | 0.021 |
| 10585 | SGPP2 | -1.64 | 0.022 | -0.25 | 0.827 |
| 10586 | LINC00896 | 1.33 | 0.022 | 2.41 | 0.016 |
| 10587 | TDRD7 | -1.43 | 0.022 | -0.70 | $4.1×10^{-5}$ |
| 10588 | ENSG00000286310.1 | 1.43 | 0.022 | 2.11 | 0.021 |
| 10589 | HSPA8 | -0.37 | 0.022 | -0.47 | $7.9×10^{-6}$ |
| 10590 | BRIP1 | -2.16 | 0.022 | -1.36 | $6.6×10^{-6}$ |
| 10591 | MRNIP | 0.23 | 0.022 | 0.23 | 0.062 |
| 10592 | NCK1-DT | -0.44 | 0.022 | -0.63 | 0.006 |
| 10593 | LINC02273 | 1.22 | 0.022 | 1.36 | 0.12 |
| 10594 | ARHGAP27P1-BPTFP1-KPNA2P3 | -0.37 | 0.022 | 0.07 | 0.806 |
| 10595 | TMEM191B | 0.63 | 0.022 | 0.39 | 0.043 |
| 10596 | ENSG00000262526.2 | 2.47 | 0.022 | 3.79 | 0.015 |
| 10597 | ELOCP19 | -1.20 | 0.022 | -0.73 | 0.452 |

| Rank | Gene identifier | Versus all log2FC | Versus all q value | Versus healthy log2FC | Versus healthy q value |
| --- | --- | --- | --- | --- | --- |
| 10598 | HLA-DPA1 | 0.77 | 0.022 | 1.24 | 0.002 |
| 10599 | RASGRP1 | 1.53 | 0.022 | 1.57 | 0.087 |
| 10600 | ENSG00000279649.1 | 1.25 | 0.022 | 2.82 | 0.001 |
| 10601 | GPR55 | 1.35 | 0.022 | 1.40 | 0.13 |
| 10602 | LPIN1 | -0.62 | 0.022 | -1.14 | $5.6×10^{-6}$ |
| 10603 | RCOR3 | -0.37 | 0.022 | -0.69 | $1.4×10^{-4}$ |
| 10604 | ENSG00000261069.3 | 1.83 | 0.022 | 1.11 | 0.152 |
| 10605 | ZNF354A | -0.31 | 0.022 | -0.30 | 0.029 |
| 10606 | ZNF658B | 1.33 | 0.022 | 0.71 | 0.177 |
| 10607 | CELF4 | 1.35 | 0.022 | 1.54 | 0.056 |
| 10608 | ENSG00000230979.3 | 0.95 | 0.022 | 0.25 | 0.59 |
| 10609 | ENSG00000253983.3 | -1.27 | 0.022 | 0.14 | 0.871 |
| 10610 | ATP6V1B2 | -0.70 | 0.022 | -0.48 | $8.0×10^{-4}$ |
| 10611 | LUC7L2 | -0.26 | 0.022 | -0.39 | $5.6×10^{-4}$ |
| 10612 | DNAH12 | -1.44 | 0.022 | -0.61 | 0.367 |
| 10613 | KIF24 | -0.48 | 0.022 | -0.81 | $4.2×10^{-5}$ |
| 10614 | PUF60 | -0.24 | 0.022 | -0.13 | 0.135 |
| 10615 | ENSG00000244757.1 | 1.31 | 0.022 | 1.67 | 0.03 |
| 10616 | LHCGR | 1.45 | 0.022 | 1.76 | 0.016 |
| 10617 | RUNDC3A-AS1 | 0.85 | 0.022 | 0.75 | 0.113 |
| 10618 | IZUMO2 | -1.14 | 0.022 | -0.15 | 0.806 |
| 10619 | PDHA1 | 0.28 | 0.022 | -0.04 | 0.676 |
| 10620 | SLC25A10 | 0.53 | 0.022 | -0.13 | 0.343 |
| 10621 | MUC3A | 1.63 | 0.022 | 3.49 | $2.4×10^{-4}$ |
| 10622 | FRY | -0.44 | 0.022 | -0.84 | $5.2×10^{-4}$ |
| 10623 | HMBS | 0.29 | 0.022 | 0.15 | 0.276 |
| 10624 | ENSG00000273211.1 | 1.22 | 0.022 | 0.83 | 0.261 |
| 10625 | ENSG00000285238.2 | 2.41 | 0.023 | 2.87 | 0.129 |
| 10626 | HERC2P2 | 0.30 | 0.023 | 0.49 | $1.4×10^{-4}$ |
| 10627 | MOB3B | -1.64 | 0.023 | -0.63 | 0.452 |
| 10628 | MAP2K6 | -1.51 | 0.023 | -2.02 | $1.5×10^{-5}$ |
| 10629 | RFXANK | -0.25 | 0.023 | -0.24 | 0.022 |
| 10630 | KIFC3 | 0.58 | 0.023 | 0.64 | 0.001 |
| 10631 | CPNE5 | 1.40 | 0.023 | 3.68 | $1.7×10^{-5}$ |
| 10632 | URM1 | -0.25 | 0.023 | -0.40 | $2.9×10^{-5}$ |
| 10633 | UQCC1 | 0.33 | 0.023 | 0.43 | $2.2×10^{-4}$ |
| 10634 | FGF7P6 | 1.29 | 0.023 | 0.73 | 0.395 |
| 10635 | YBX1P1 | 0.89 | 0.023 | 0.28 | 0.437 |
| 10636 | ARRDC1 | -0.47 | 0.023 | -0.64 | $5.8×10^{-5}$ |
| 10637 | ANLN | -0.66 | 0.023 | -1.17 | $2.8×10^{-6}$ |
| 10638 | ENSG00000286662.2 | 1.04 | 0.023 | 0.78 | 0.154 |
| 10639 | TRAK2 | -0.43 | 0.023 | -0.50 | 0.001 |
| 10640 | AFAP1L1 | -0.62 | 0.023 | -0.68 | $2.8×10^{-5}$ |
| 10641 | LSMEM2 | 1.31 | 0.023 | 1.44 | 0.088 |
| 10642 | ENSG00000286913.1 | -1.50 | 0.023 | -0.35 | 0.424 |
| 10643 | CCDC50 | -0.43 | 0.023 | -0.23 | 0.014 |
| 10644 | ENSG00000273027.1 | 1.12 | 0.023 | 1.30 | 0.143 |
| 10645 | ENSG00000255621.1 | 1.37 | 0.023 | 1.44 | 0.09 |
| 10646 | ARHGEF16 | 1.21 | 0.023 | 1.54 | 0.015 |
| 10647 | GK4P | -1.29 | 0.023 | -0.15 | 0.806 |

| Rank | Gene identifier | Versus all log2FC | Versus all q value | Versus healthy log2FC | Versus healthy q value |
| --- | --- | --- | --- | --- | --- |
| 10648 | EBLN1 | 1.51 | 0.023 | 2.11 | 0.003 |
| 10649 | SEC22B | -0.47 | 0.023 | -0.16 | 0.049 |
| 10650 | ENSG00000288523.1 | 0.94 | 0.023 | 1.47 | 0.017 |
| 10651 | MYH13 | 1.46 | 0.023 | 1.81 | 0.025 |
| 10652 | RNU6-703P | 0.91 | 0.023 | 1.16 | 0.178 |
| 10653 | USP41 | -2.15 | 0.023 | -0.18 | 0.865 |
| 10654 | AMOTL2 | -0.52 | 0.023 | -0.07 | 0.596 |
| 10655 | RNF139-DT | 0.94 | 0.023 | 1.87 | 0.024 |
| 10656 | CACHD1 | -0.34 | 0.023 | -0.31 | 0.025 |
| 10657 | LSM11 | 0.36 | 0.023 | 0.20 | 0.157 |
| 10658 | MRPL54 | 0.21 | 0.023 | 0.28 | 0.05 |
| 10659 | CCNDBP1 | 0.43 | 0.023 | -0.06 | 0.415 |
| 10660 | ENSG00000273203.1 | 0.65 | 0.023 | 1.27 | 0.008 |
| 10661 | NKTR | -0.21 | 0.023 | -0.25 | 0.044 |
| 10662 | MTMR6 | -0.33 | 0.023 | -0.43 | 0.001 |
| 10663 | ENSG00000261459.1 | 2.29 | 0.023 | 3.54 | 0.04 |
| 10664 | SPG7 | -0.32 | 0.023 | -0.47 | $4.4×10^{-5}$ |
| 10665 | ZC2HC1A | -0.57 | 0.023 | -1.01 | $2.7×10^{-4}$ |
| 10666 | STK24P1 | -0.96 | 0.023 | -0.41 | 0.511 |
| 10667 | NELFCD | 0.19 | 0.023 | 0.09 | 0.275 |
| 10668 | ENSG00000266495.1 | -1.16 | 0.023 | -0.94 | 0.333 |
| 10669 | SAA1 | -2.01 | 0.023 | -1.20 | 0.207 |
| 10670 | ENSG00000276718.1 | -1.42 | 0.023 | 0.10 | 0.914 |
| 10671 | ENSG00000256206.2 | 1.86 | 0.023 | 2.88 | 0.026 |
| 10672 | ANGPTL5 | 0.85 | 0.023 | 0.67 | 0.073 |
| 10673 | ENSG00000281039.1 | 1.71 | 0.023 | 1.84 | 0.102 |
| 10674 | SLX4IP | 0.32 | 0.023 | 0.01 | 0.961 |
| 10675 | TUBD1 | -0.78 | 0.023 | -0.73 | 0.002 |
| 10676 | SOCS2 | 0.38 | 0.023 | 0.61 | $2.5×10^{-4}$ |
| 10677 | ODCP | -1.69 | 0.023 | -0.78 | 0.462 |
| 10678 | MRPL53 | 0.31 | 0.023 | 0.14 | 0.26 |
| 10679 | ENSG00000272842.1 | 1.26 | 0.023 | 0.92 | 0.051 |
| 10680 | H3P4 | 0.95 | 0.023 | 1.09 | 0.031 |
| 10681 | ZCCHC10 | -0.49 | 0.023 | -0.09 | 0.6 |
| 10682 | BTG4 | 1.40 | 0.023 | 1.98 | 0.019 |
| 10683 | ENSG00000216775.4 | 0.77 | 0.023 | -0.07 | 0.751 |
| 10684 | FBXL5 | -0.47 | 0.023 | -0.58 | $1.6×10^{-4}$ |
| 10685 | PPIAL4E | 1.12 | 0.023 | 1.70 | 0.021 |
| 10686 | CDC42BPA | -0.41 | 0.023 | -0.83 | $1.7×10^{-4}$ |
| 10687 | JADE2 | -0.71 | 0.023 | -0.33 | $6.6×10^{-5}$ |
| 10688 | GLIPR1L2 | 0.99 | 0.023 | 0.84 | 0.042 |
| 10689 | ATP8B4 | -0.80 | 0.024 | 0.34 | 0.283 |
| 10690 | LINC01623 | -1.81 | 0.024 | -0.15 | 0.806 |
| 10691 | TMEM139 | 2.56 | 0.024 | 5.36 | $2.3×10^{-7}$ |
| 10692 | CDRT15P4 | -1.52 | 0.024 | -0.78 | 0.191 |
| 10693 | ENSG00000283459.1 | 1.29 | 0.024 | 1.13 | 0.214 |
| 10694 | ENSG00000259522.3 | 0.75 | 0.024 | 1.25 | 0.036 |
| 10695 | CHASERR | -0.44 | 0.024 | -0.06 | 0.721 |
| 10696 | CRLF3 | -0.26 | 0.024 | -0.17 | 0.132 |
| 10697 | PPM1E | -1.24 | 0.024 | -0.20 | 0.781 |

| Rank | Gene identifier | Versus all log2FC | Versus all q value | Versus healthy log2FC | Versus healthy q value |
| --- | --- | --- | --- | --- | --- |
| 10698 | SCP2 | 0.36 | 0.024 | -0.01 | 0.874 |
| 10699 | ENSG00000270697.1 | 1.20 | 0.024 | 1.48 | 0.133 |
| 10700 | FBXO34-AS1 | 0.97 | 0.024 | 1.01 | 0.234 |
| 10701 | CSRNP2 | 0.51 | 0.024 | 1.02 | $2.3×10^{-8}$ |
| 10702 | NDUFS1 | -0.29 | 0.024 | -0.50 | $2.2×10^{-4}$ |
| 10703 | TCP1 | 0.29 | 0.024 | 0.04 | 0.714 |
| 10704 | C7ORF31 | -0.77 | 0.024 | -0.58 | 0.004 |
| 10705 | GULP1 | -0.84 | 0.024 | -0.76 | $8.4×10^{-6}$ |
| 10706 | ENSG00000260331.1 | 1.14 | 0.024 | 1.33 | 0.124 |
| 10707 | SESN1 | 0.42 | 0.024 | 0.12 | 0.348 |
| 10708 | TET1 | -0.95 | 0.024 | -1.73 | $3.6×10^{-5}$ |
| 10709 | ENSG00000272911.1 | -1.33 | 0.024 | -0.69 | 0.437 |
| 10710 | MTERF1 | -0.34 | 0.024 | -0.00 | 0.997 |
| 10711 | TATDN1 | -0.31 | 0.024 | -0.41 | 0.001 |
| 10712 | NFIL3 | -0.61 | 0.024 | 0.10 | 0.399 |
| 10713 | ENSG00000253853.3 | -1.30 | 0.024 | -0.76 | 0.452 |
| 10714 | MUC4 | -1.93 | 0.024 | -0.15 | 0.84 |
| 10715 | DOCK2 | -0.87 | 0.024 | -0.48 | 0.064 |
| 10716 | ZNF691 | 0.25 | 0.024 | 0.09 | 0.507 |
| 10717 | BACH2 | -1.10 | 0.024 | -0.75 | 0.051 |
| 10718 | SH3BP5 | -0.57 | 0.024 | -0.77 | $1.6×10^{-5}$ |
| 10719 | PHACTR4 | -0.97 | 0.024 | -0.03 | 0.771 |
| 10720 | STAM-DT | 0.93 | 0.024 | 1.46 | 0.004 |
| 10721 | VAT1 | 0.45 | 0.024 | -0.00 | 0.984 |
| 10722 | CCNB1IP1 | 0.39 | 0.024 | 0.28 | 0.008 |
| 10723 | SLC2A3 | -0.74 | 0.024 | -0.36 | 0.003 |
| 10724 | COPS7A | 0.33 | 0.024 | -0.08 | 0.249 |
| 10725 | LIN7A | 0.39 | 0.024 | 0.05 | 0.706 |
| 10726 | PEX5L | -1.89 | 0.024 | 0.62 | 0.606 |
| 10727 | CYTOR | -0.63 | 0.024 | -0.13 | 0.268 |
| 10728 | RABL3 | -0.25 | 0.024 | -0.28 | 0.024 |
| 10729 | ATL2 | -0.35 | 0.024 | -0.40 | 0.002 |
| 10730 | ENSG00000214754.3 | 1.08 | 0.024 | 0.75 | 0.381 |
| 10731 | ENSG00000278266.1 | 0.99 | 0.024 | 1.54 | $3.5×10^{-4}$ |
| 10732 | TAB1 | -0.55 | 0.024 | -0.60 | $1.2×10^{-5}$ |
| 10733 | CALCOCO1 | -0.42 | 0.024 | -0.08 | 0.572 |
| 10734 | ZNF662 | 0.66 | 0.024 | 1.29 | 0.001 |
| 10735 | STEAP2 | 0.27 | 0.024 | 0.24 | 0.115 |
| 10736 | ENTPD1-AS1 | 0.30 | 0.024 | 0.30 | 0.039 |
| 10737 | FAM83G | 0.77 | 0.024 | 1.23 | $6.5×10^{-6}$ |
| 10738 | ENSG00000272814.1 | -1.03 | 0.024 | -0.76 | 0.282 |
| 10739 | ENSG00000288043.1 | 1.29 | 0.024 | 2.02 | 0.006 |
| 10740 | SPATA12 | 1.58 | 0.024 | 1.39 | 0.056 |
| 10741 | CARMIL3 | 0.89 | 0.024 | 0.40 | 0.247 |
| 10742 | RCAN3 | 0.50 | 0.024 | 0.01 | 0.932 |
| 10743 | NSMF | 0.28 | 0.024 | 0.09 | 0.239 |
| 10744 | CUTA | 0.23 | 0.024 | 0.29 | 0.014 |
| 10745 | MIF4GD-DT | 0.88 | 0.024 | 0.45 | 0.302 |
| 10746 | ENSG00000206651.1 | 1.20 | 0.024 | 1.79 | 0.008 |
| 10747 | LTA | 1.59 | 0.024 | 2.62 | 0.004 |

| Rank | Gene identifier | Versus all log2FC | Versus all q value | Versus healthy log2FC | Versus healthy q value |
| --- | --- | --- | --- | --- | --- |
| 10748 | CCR1 | 1.00 | 0.024 | 1.30 | $1.1×10^{-4}$ |
| 10749 | GLYCTK | -0.35 | 0.024 | -0.49 | 0.002 |
| 10750 | LINC02783 | 1.26 | 0.024 | 1.09 | 0.206 |
| 10751 | GNG12 | -0.27 | 0.024 | -0.31 | $3.8×10^{-4}$ |
| 10752 | NEURL1 | 0.74 | 0.024 | 1.29 | 0.025 |
| 10753 | FGF2 | -1.18 | 0.024 | 0.06 | 0.542 |
| 10754 | DDX20 | 0.28 | 0.024 | 0.44 | $3.1×10^{-4}$ |
| 10755 | AAGAB | -0.26 | 0.024 | -0.22 | 0.006 |
| 10756 | EWSR1 | -0.38 | 0.024 | 0.02 | 0.827 |
| 10757 | SLC4A2 | 0.23 | 0.024 | 0.18 | 0.04 |
| 10758 | ENSG00000285548.1 | 1.20 | 0.024 | 1.56 | 0.057 |
| 10759 | ENSG00000279329.1 | -0.54 | 0.025 | -0.16 | 0.773 |
| 10760 | RPL7P12 | 1.14 | 0.025 | 1.13 | 0.162 |
| 10761 | SCARNA21 | 1.02 | 0.025 | 1.26 | 0.081 |
| 10762 | CEACAM19 | 0.69 | 0.025 | 1.55 | $2.7×10^{-5}$ |
| 10763 | CCDC141 | 1.39 | 0.025 | 0.99 | 0.25 |
| 10764 | ITSN1 | -0.43 | 0.025 | -0.86 | $6.0×10^{-5}$ |
| 10765 | SCN11A | -1.20 | 0.025 | -0.63 | 0.358 |
| 10766 | NUP107-DT | 1.07 | 0.025 | 0.30 | 0.556 |
| 10767 | ENPP6 | 1.21 | 0.025 | 1.21 | 0.098 |
| 10768 | NBDY | -0.21 | 0.025 | -0.29 | 0.007 |
| 10769 | CADM1 | -0.68 | 0.025 | -0.11 | 0.691 |
| 10770 | ENSG00000270048.1 | 1.19 | 0.025 | 1.73 | 0.017 |
| 10771 | DIMT1 | -0.31 | 0.025 | -0.53 | $6.9×10^{-4}$ |
| 10772 | GRP | 1.29 | 0.025 | 1.63 | 0.059 |
| 10773 | ENSG00000289574.1 | -0.83 | 0.025 | -0.63 | 0.276 |
| 10774 | ENSG00000277050.1 | 1.05 | 0.025 | 2.50 | 0.005 |
| 10775 | MAP7D3 | -0.49 | 0.025 | -0.91 | $1.3×10^{-4}$ |
| 10776 | HDAC11 | 0.43 | 0.025 | 0.13 | 0.263 |
| 10777 | ENSG00000287886.1 | 0.85 | 0.025 | 1.03 | 0.033 |
| 10778 | RBM3 | 0.40 | 0.025 | 0.08 | 0.203 |
| 10779 | GNG12-AS1 | -0.96 | 0.025 | -1.49 | $8.8×10^{-4}$ |
| 10780 | ENSG00000250360.1 | -2.14 | 0.025 | -0.15 | 0.806 |
| 10781 | KRTDAP | 0.92 | 0.025 | 1.34 | 0.042 |
| 10782 | MRPL14 | -0.24 | 0.025 | -0.11 | 0.32 |
| 10783 | ENSG00000289143.1 | -1.48 | 0.025 | -2.22 | 0.022 |
| 10784 | GPR89B | -0.43 | 0.025 | -0.31 | 0.146 |
| 10785 | SLC22A17 | 0.51 | 0.025 | 0.34 | 0.005 |
| 10786 | FAM170B-AS1 | 1.69 | 0.025 | 2.64 | 0.003 |
| 10787 | KCNJ12 | 0.87 | 0.025 | 0.95 | 0.023 |
| 10788 | RBM11 | 1.54 | 0.025 | 2.07 | 0.008 |
| 10789 | CNTFR | 1.53 | 0.025 | 1.63 | 0.055 |
| 10790 | ENSG00000283265.1 | -1.73 | 0.025 | -0.67 | 0.372 |
| 10791 | ALCAM | -0.59 | 0.025 | -0.23 | 0.021 |
| 10792 | DENND1C | -1.97 | 0.025 | -0.37 | 0.741 |
| 10793 | TPGS2 | 0.29 | 0.025 | 0.10 | 0.14 |
| 10794 | NOL12 | 0.22 | 0.025 | 0.28 | 0.02 |
| 10795 | AKNAD1 | -1.11 | 0.025 | -1.19 | 0.013 |
| 10796 | IRAK1 | 0.30 | 0.025 | 0.21 | 0.025 |
| 10797 | DTX2P1-UPK3BP1-PMS2P11 | -0.24 | 0.025 | -0.05 | 0.739 |

| Rank | Gene identifier | Versus all log2FC | Versus all q value | Versus healthy log2FC | Versus healthy q value |
| --- | --- | --- | --- | --- | --- |
| 10798 | CGB8 | 1.80 | 0.025 | 2.18 | 0.079 |
| 10799 | ENSG00000288046.1 | 1.05 | 0.025 | 1.15 | 0.01 |
| 10800 | ENSG00000279891.1 | 1.40 | 0.025 | 1.71 | 0.032 |
| 10801 | CASP8 | -0.68 | 0.025 | -0.24 | 0.023 |
| 10802 | ENSG00000258674.5 | 0.81 | 0.025 | 1.07 | 0.118 |
| 10803 | VIM | -0.54 | 0.025 | -1.04 | $1.6×10^{-7}$ |
| 10804 | COPA | -0.25 | 0.025 | -0.47 | $8.9×10^{-6}$ |
| 10805 | KNL1 | -0.61 | 0.025 | -1.24 | $2.7×10^{-6}$ |
| 10806 | HNRNPA1P35 | -1.12 | 0.025 | -1.28 | 0.028 |
| 10807 | ENSG00000270462.1 | 1.11 | 0.025 | 1.58 | 0.02 |
| 10808 | SLC35B2 | 0.32 | 0.025 | 0.17 | 0.019 |
| 10809 | ENSG00000234350.6 | 1.07 | 0.025 | 1.24 | 0.1 |
| 10810 | ENSG00000287294.1 | 1.23 | 0.025 | 1.83 | 0.026 |
| 10811 | PLCG2 | -0.93 | 0.025 | -0.46 | 0.041 |
| 10812 | PLPP2 | -0.48 | 0.025 | -0.51 | $7.6×10^{-4}$ |
| 10813 | HACD3 | 0.30 | 0.025 | 0.06 | 0.322 |
| 10814 | ENSG00000231530.1 | 1.22 | 0.025 | 0.87 | 0.254 |
| 10815 | ENSG00000271855.1 | 1.04 | 0.025 | 1.99 | 0.008 |
| 10816 | PRX | 0.53 | 0.025 | 0.09 | 0.484 |
| 10817 | ESCO2 | -0.75 | 0.025 | -1.49 | $7.4×10^{-6}$ |
| 10818 | ENSG00000243517.1 | 0.74 | 0.025 | 0.70 | 0.196 |
| 10819 | IFNE | -1.04 | 0.025 | -0.96 | 0.131 |
| 10820 | ARHGAP11B | -0.58 | 0.025 | -0.42 | 0.28 |
| 10821 | KCNK15-AS1 | 0.65 | 0.025 | 0.16 | 0.61 |
| 10822 | PXDNL | -1.05 | 0.025 | -0.13 | 0.875 |
| 10823 | METAP1D | 0.56 | 0.026 | -0.16 | 0.204 |
| 10824 | ENSG00000232936.6 | 1.18 | 0.026 | 1.58 | 0.042 |
| 10825 | SGK1 | -0.73 | 0.026 | -0.13 | 0.169 |
| 10826 | SNRPA | -0.14 | 0.026 | -0.12 | 0.137 |
| 10827 | JSRP1 | 0.68 | 0.026 | 1.51 | 0.004 |
| 10828 | ENSG00000272386.1 | 1.27 | 0.026 | 2.01 | 0.005 |
| 10829 | EMC8 | 0.21 | 0.026 | 0.29 | 0.004 |
| 10830 | ENSG00000273384.1 | -1.29 | 0.026 | -1.99 | 0.011 |
| 10831 | COL1A2 | -0.75 | 0.026 | -1.15 | $4.0×10^{-6}$ |
| 10832 | UNGP3 | 1.34 | 0.026 | 1.82 | 0.033 |
| 10833 | MOSPD1 | 0.62 | 0.026 | 0.67 | $1.7×10^{-6}$ |
| 10834 | ENSG00000273233.1 | 1.31 | 0.026 | 0.66 | 0.507 |
| 10835 | NAALADL2 | -0.57 | 0.026 | -1.02 | $1.7×10^{-5}$ |
| 10836 | RAVER1 | 0.23 | 0.026 | 0.39 | $9.7×10^{-4}$ |
| 10837 | WWP1 | -0.32 | 0.026 | -0.61 | $1.8×10^{-4}$ |
| 10838 | EIF4A1P7 | -1.07 | 0.026 | -0.73 | 0.234 |
| 10839 | FAM131A | 0.38 | 0.026 | 0.36 | 0.006 |
| 10840 | ANKFY1 | -0.69 | 0.026 | -0.32 | 0.008 |
| 10841 | ENSG00000223774.5 | 1.21 | 0.026 | 1.51 | 0.032 |
| 10842 | KHSRP | 0.21 | 0.026 | 0.19 | 0.041 |
| 10843 | C6ORF163 | 0.99 | 0.026 | 0.81 | 0.243 |
| 10844 | LINC02910 | 1.05 | 0.026 | 0.46 | 0.629 |
| 10845 | ENSG00000229771.2 | -1.44 | 0.026 | -1.18 | 0.206 |
| 10846 | ENSG00000280195.1 | -0.62 | 0.026 | -1.11 | $4.1×10^{-4}$ |
| 10847 | H2BC16P | 0.94 | 0.026 | 1.36 | 0.077 |

| Rank | Gene identifier | Versus all log2FC | Versus all q value | Versus healthy log2FC | Versus healthy q value |
| --- | --- | --- | --- | --- | --- |
| 10848 | FEZ2 | -0.25 | 0.026 | -0.13 | 0.082 |
| 10849 | HGD | 1.34 | 0.026 | 1.44 | 0.13 |
| 10850 | NFATC2IP | -0.41 | 0.026 | -0.04 | 0.711 |
| 10851 | ENSG00000279875.1 | 1.29 | 0.026 | 1.69 | 0.048 |
| 10852 | ENSG00000272153.1 | -1.24 | 0.026 | -0.06 | 0.935 |
| 10853 | AFTPH-DT | 1.17 | 0.026 | 1.31 | 0.068 |
| 10854 | BBS7-DT | 1.43 | 0.026 | 1.94 | 0.042 |
| 10855 | GTF2I | -0.49 | 0.026 | -0.78 | $4.6×10^{-5}$ |
| 10856 | ALDH3B1 | 0.57 | 0.026 | 0.06 | 0.634 |
| 10857 | ENSG00000249839.1 | 1.69 | 0.026 | 1.28 | 0.179 |
| 10858 | FRMD8 | -0.53 | 0.026 | -0.29 | 0.012 |
| 10859 | ENSG00000272420.1 | 1.24 | 0.026 | 0.77 | 0.311 |
| 10860 | STS | 0.21 | 0.026 | 0.32 | 0.006 |
| 10861 | ENSG00000274922.2 | -0.96 | 0.026 | -0.96 | 0.008 |
| 10862 | CCDC68 | 1.25 | 0.026 | 2.13 | 0.002 |
| 10863 | ENSG00000254400.1 | 1.22 | 0.026 | 2.87 | $3.5×10^{-4}$ |
| 10864 | ENSG00000267943.1 | 1.09 | 0.026 | 1.49 | 0.069 |
| 10865 | MAPK3 | 0.45 | 0.026 | 0.05 | 0.611 |
| 10866 | ENSG00000272755.1 | -1.39 | 0.026 | -0.74 | 0.273 |
| 10867 | ENSG00000261386.2 | 1.26 | 0.026 | 1.83 | 0.017 |
| 10868 | CNN2 | -0.64 | 0.026 | -1.20 | $7.2×10^{-7}$ |
| 10869 | BHMT2 | 0.42 | 0.026 | 0.33 | 0.004 |
| 10870 | ENSG00000244260.2 | 1.32 | 0.026 | 0.80 | 0.361 |
| 10871 | TPD52L1 | 1.12 | 0.026 | 2.53 | 0.001 |
| 10872 | MYDGF | 0.34 | 0.026 | 0.50 | $5.4×10^{-4}$ |
| 10873 | COMMD5 | -0.25 | 0.027 | -0.14 | 0.178 |
| 10874 | HSF2 | -0.32 | 0.027 | -0.22 | 0.17 |
| 10875 | ZNF487 | 0.42 | 0.027 | 0.22 | 0.137 |
| 10876 | ENSG00000259820.1 | -0.95 | 0.027 | 0.11 | 0.792 |
| 10877 | TAF11 | -0.26 | 0.027 | -0.11 | 0.391 |
| 10878 | FGD1 | -0.48 | 0.027 | -0.86 | $4.7×10^{-6}$ |
| 10879 | TMEM62 | -1.43 | 0.027 | -0.70 | $2.1×10^{-5}$ |
| 10880 | EOGT | -0.24 | 0.027 | -0.36 | $4.7×10^{-4}$ |
| 10881 | ENSG00000241219.2 | 1.20 | 0.027 | 1.80 | 0.011 |
| 10882 | EBLN3P | 0.22 | 0.027 | 0.20 | 0.012 |
| 10883 | TSPAN31 | 0.23 | 0.027 | 0.17 | 0.075 |
| 10884 | ENSG00000258450.1 | 1.07 | 0.027 | 1.70 | 0.034 |
| 10885 | LINC01144 | 1.05 | 0.027 | 1.39 | 0.077 |
| 10886 | SUCLA2 | -0.24 | 0.027 | -0.41 | 0.002 |
| 10887 | PYCR3 | -0.34 | 0.027 | -0.37 | 0.015 |
| 10888 | ZNF566-AS1 | -0.47 | 0.027 | -0.15 | 0.56 |
| 10889 | DAXX | 0.30 | 0.027 | 0.42 | $1.0×10^{-3}$ |
| 10890 | MALAT1 | -0.50 | 0.027 | -0.12 | 0.638 |
| 10891 | ENSG00000253671.3 | 1.39 | 0.027 | 1.89 | 0.027 |
| 10892 | LINC02617 | 1.30 | 0.027 | 1.31 | 0.172 |
| 10893 | IGSF9 | 1.58 | 0.027 | 3.23 | $2.3×10^{-5}$ |
| 10894 | ENSG00000261839.1 | 1.23 | 0.027 | 2.12 | 0.015 |
| 10895 | NHLRC3 | -1.05 | 0.027 | -0.62 | 0.001 |
| 10896 | IRF9 | -0.72 | 0.027 | -0.21 | 0.153 |
| 10897 | ENSG00000267745.1 | -1.16 | 0.027 | -0.11 | 0.763 |

| Rank | Gene identifier | Versus all log2FC | Versus all q value | Versus healthy log2FC | Versus healthy q value |
| --- | --- | --- | --- | --- | --- |
| 10898 | IKBKB | -0.41 | 0.027 | -0.25 | 0.017 |
| 10899 | MIR23AHG | -0.53 | 0.027 | 0.29 | 0.112 |
| 10900 | CDCA4P4 | 1.04 | 0.027 | 0.92 | 0.179 |
| 10901 | WDR77 | 0.17 | 0.027 | 0.17 | 0.08 |
| 10902 | IFNAR2 | -0.90 | 0.027 | -0.30 | 0.038 |
| 10903 | PABPC4L | 0.62 | 0.027 | 0.70 | 0.171 |
| 10904 | ENSG00000261098.1 | -0.92 | 0.027 | -0.78 | 0.189 |
| 10905 | STX8 | -0.35 | 0.027 | -0.57 | $6.8×10^{-5}$ |
| 10906 | RFC4 | -0.47 | 0.027 | -0.95 | $4.6×10^{-6}$ |
| 10907 | PAX3 | -0.96 | 0.027 | -0.32 | 0.016 |
| 10908 | DCDC2B | 1.07 | 0.027 | 1.48 | 0.079 |
| 10909 | CYS1 | 0.70 | 0.027 | 0.13 | 0.669 |
| 10910 | RPRD1B | -0.21 | 0.027 | -0.17 | 0.034 |
| 10911 | PKP4 | -0.47 | 0.027 | -0.89 | $3.6×10^{-5}$ |
| 10912 | MIS18A | -0.39 | 0.027 | -0.76 | $3.0×10^{-5}$ |
| 10913 | SNX4 | -0.48 | 0.027 | -0.55 | 0.001 |
| 10914 | PCDHB18P | 1.38 | 0.027 | 0.83 | 0.229 |
| 10915 | ENSG00000235538.5 | 0.86 | 0.027 | 1.16 | 0.069 |
| 10916 | CEP76 | -0.28 | 0.027 | -0.54 | $6.4×10^{-4}$ |
| 10917 | PSG9 | 0.46 | 0.027 | 1.02 | $6.8×10^{-4}$ |
| 10918 | CCNA2 | -0.59 | 0.027 | -1.13 | $1.9×10^{-5}$ |
| 10919 | SLCO5A1-AS1 | -1.47 | 0.027 | -0.01 | 0.994 |
| 10920 | ARHGEF1 | -0.42 | 0.027 | -0.44 | $1.4×10^{-4}$ |
| 10921 | FAM53B | -0.57 | 0.027 | -0.41 | $4.9×10^{-5}$ |
| 10922 | ENSG00000289489.1 | 1.09 | 0.027 | 1.74 | 0.01 |
| 10923 | DUX4L9 | -1.68 | 0.027 | -0.15 | 0.806 |
| 10924 | ANXA2P2 | -0.53 | 0.027 | -0.55 | 0.112 |
| 10925 | MAP2K4P1 | 1.13 | 0.027 | 0.80 | 0.108 |
| 10926 | RARG | -0.41 | 0.027 | -0.76 | $5.1×10^{-7}$ |
| 10927 | ENSG00000286442.1 | 1.22 | 0.027 | 1.83 | 0.029 |
| 10928 | MOB1A | -0.36 | 0.027 | -0.12 | 0.128 |
| 10929 | NEXMIF | -1.29 | 0.027 | -0.33 | 0.667 |
| 10930 | ENSG00000270426.1 | 1.05 | 0.027 | 2.05 | 0.004 |
| 10931 | ENSG00000276166.1 | -1.21 | 0.027 | -0.96 | 0.297 |
| 10932 | TOX2 | 0.86 | 0.027 | -0.04 | 0.724 |
| 10933 | SLU7 | 0.37 | 0.027 | 0.70 | $3.2×10^{-6}$ |
| 10934 | ODF2L | -0.61 | 0.028 | -0.35 | 0.005 |
| 10935 | EIF2AK3 | -0.37 | 0.028 | -0.42 | 0.009 |
| 10936 | GDF5 | 0.78 | 0.028 | 0.05 | 0.9 |
| 10937 | ENSG00000224789.1 | -2.26 | 0.028 | 0.15 | 0.825 |
| 10938 | RXFP3 | -1.18 | 0.028 | -0.00 | 1 |
| 10939 | C4ORF48 | 0.40 | 0.028 | 0.41 | 0.029 |
| 10940 | ENSG00000286540.1 | -1.25 | 0.028 | -0.47 | 0.558 |
| 10941 | ZNF517 | 0.44 | 0.028 | 0.22 | 0.1 |
| 10942 | KANSL1-AS1 | 0.45 | 0.028 | 0.39 | 0.161 |
| 10943 | SNORD17 | 1.07 | 0.028 | 0.77 | 0.119 |
| 10944 | FIGNL1 | 0.44 | 0.028 | 0.02 | 0.901 |
| 10945 | ABCD4 | 0.27 | 0.028 | 0.30 | $1.0×10^{-3}$ |
| 10946 | ENSG00000272195.1 | 0.89 | 0.028 | 0.95 | 0.164 |
| 10947 | PHEX | 1.03 | 0.028 | -0.06 | 0.721 |

| Rank | Gene identifier | Versus all log2FC | Versus all q value | Versus healthy log2FC | Versus healthy q value |
| --- | --- | --- | --- | --- | --- |
| 10948 | TMEM267 | 0.36 | 0.028 | 0.12 | 0.371 |
| 10949 | PLEKHA4 | -1.97 | 0.028 | -0.70 | $6.1×10^{-5}$ |
| 10950 | RN7SL513P | 0.91 | 0.028 | 1.22 | 0.107 |
| 10951 | HSPA13 | 0.60 | 0.028 | 0.99 | $4.6×10^{-7}$ |
| 10952 | TMEM254-AS1 | 0.43 | 0.028 | 0.15 | 0.61 |
| 10953 | SPATS2L | -0.45 | 0.028 | -0.29 | 0.048 |
| 10954 | ENSG00000274943.1 | -1.40 | 0.028 | -1.11 | 0.278 |
| 10955 | MTTP | -1.66 | 0.028 | -1.33 | 0.182 |
| 10956 | ENSG00000288886.1 | 1.34 | 0.028 | 1.21 | 0.112 |
| 10957 | ENSG00000255284.3 | 0.56 | 0.028 | 0.40 | 0.022 |
| 10958 | ENSG00000276527.1 | 0.63 | 0.028 | 0.42 | 0.254 |
| 10959 | P2RY4 | 1.35 | 0.028 | 1.47 | 0.069 |
| 10960 | DPH2 | 0.61 | 0.028 | 1.17 | $7.0×10^{-5}$ |
| 10961 | NMB | 0.50 | 0.028 | 0.77 | $2.0×10^{-4}$ |
| 10962 | ARCN1 | -0.16 | 0.028 | -0.13 | 0.102 |
| 10963 | MAP1LC3B2 | 0.54 | 0.028 | 1.01 | $8.7×10^{-6}$ |
| 10964 | PPP1R26P1 | -1.23 | 0.028 | 0.24 | 0.687 |
| 10965 | HMGB1P24 | 1.29 | 0.028 | 1.33 | 0.094 |
| 10966 | GOLGA6L10 | 1.03 | 0.028 | 1.15 | $7.7×10^{-4}$ |
| 10967 | ENSG00000287951.1 | 1.29 | 0.028 | 0.82 | 0.498 |
| 10968 | ENSG00000253955.2 | 1.40 | 0.028 | 2.23 | 0.01 |
| 10969 | HEATR9 | -2.12 | 0.028 | -0.15 | 0.806 |
| 10970 | NUP210L | -1.57 | 0.028 | 0.24 | 0.808 |
| 10971 | NFS1 | -0.42 | 0.028 | -0.86 | $1.5×10^{-6}$ |
| 10972 | CDKN3 | 0.45 | 0.028 | 0.09 | 0.544 |
| 10973 | ENSG00000285744.1 | -2.17 | 0.028 | -0.90 | 0.077 |
| 10974 | BLID | -1.45 | 0.028 | 0.13 | 0.885 |
| 10975 | ENSG00000255410.2 | 1.38 | 0.028 | 2.49 | 0.006 |
| 10976 | CHRNB2 | 1.70 | 0.028 | 1.37 | 0.194 |
| 10977 | SLC30A10 | 1.26 | 0.028 | 1.48 | 0.079 |
| 10978 | POLDIP2 | 0.27 | 0.028 | -0.03 | 0.797 |
| 10979 | DCP1B | -0.58 | 0.028 | -0.40 | $7.5×10^{-4}$ |
| 10980 | SERPINH1 | -0.48 | 0.028 | -0.78 | $7.3×10^{-6}$ |
| 10981 | GFI1B | 1.42 | 0.028 | 2.39 | 0.004 |
| 10982 | SNRPB2 | 0.18 | 0.028 | 0.29 | 0.015 |
| 10983 | KIF20A | -0.71 | 0.028 | -1.12 | $1.6×10^{-5}$ |
| 10984 | CALHM6-AS1 | -1.75 | 0.028 | -0.15 | 0.806 |
| 10985 | LINC01114 | 1.40 | 0.028 | 1.74 | 0.052 |
| 10986 | FAM169B | 1.35 | 0.028 | 1.68 | 0.067 |
| 10987 | ENSG00000289154.1 | -1.19 | 0.028 | -0.64 | 0.556 |
| 10988 | GLULP4 | -1.09 | 0.029 | -0.65 | 0.33 |
| 10989 | ARHGEF17-AS1 | 0.74 | 0.029 | 0.02 | 0.951 |
| 10990 | ENSG00000286874.1 | 1.15 | 0.029 | 1.01 | 0.143 |
| 10991 | ENSG00000286116.1 | 0.91 | 0.029 | 0.53 | 0.16 |
| 10992 | EBPL | 0.33 | 0.029 | 0.17 | 0.069 |
| 10993 | WFS1 | 0.41 | 0.029 | 0.38 | $4.6×10^{-5}$ |
| 10994 | LINC00954 | 0.67 | 0.029 | 0.89 | 0.007 |
| 10995 | SLC27A4 | 0.46 | 0.029 | -0.12 | 0.141 |
| 10996 | RNU7-40P | -1.15 | 0.029 | -1.30 | 0.094 |
| 10997 | ENSG00000274767.1 | 1.09 | 0.029 | 2.22 | 0.002 |

| Rank | Gene identifier | Versus all log2FC | Versus all q value | Versus healthy log2FC | Versus healthy q value |
| --- | --- | --- | --- | --- | --- |
| 10998 | ROR2 | -0.71 | 0.029 | -0.56 | 0.002 |
| 10999 | SMIM17 | -1.10 | 0.029 | -1.25 | 0.04 |
| 11000 | KHK | 1.01 | 0.029 | 0.13 | 0.611 |
| 11001 | FUT11 | 0.30 | 0.029 | 0.27 | 0.002 |
| 11002 | VMA21 | 0.24 | 0.029 | 0.13 | 0.17 |
| 11003 | S100A5 | 0.82 | 0.029 | 0.15 | 0.753 |
| 11004 | PPT1 | 0.32 | 0.029 | 0.15 | 0.034 |
| 11005 | UBXN2A | -0.55 | 0.029 | -0.22 | 0.067 |
| 11006 | SLAMF9 | 1.06 | 0.029 | 1.64 | 0.009 |
| 11007 | MCPH1-DT | 0.41 | 0.029 | 0.00 | 0.989 |
| 11008 | ENSG00000284740.2 | 0.99 | 0.029 | 0.97 | 0.173 |
| 11009 | LINC00158 | -1.83 | 0.029 | 0.14 | 0.893 |
| 11010 | TMEM50A | -0.55 | 0.029 | -0.04 | 0.529 |
| 11011 | ENSG00000232295.7 | -1.36 | 0.029 | 0.14 | 0.916 |
| 11012 | ITGA2 | -0.97 | 0.029 | -0.19 | 0.053 |
| 11013 | GSC2 | 1.15 | 0.029 | 1.80 | 0.057 |
| 11014 | CDKL3 | -0.51 | 0.029 | -0.32 | 0.141 |
| 11015 | SGPL1 | -0.33 | 0.029 | -0.22 | 0.037 |
| 11016 | C7ORF57 | 1.68 | 0.029 | 1.14 | 0.218 |
| 11017 | SNRPG | 0.20 | 0.029 | 0.29 | 0.008 |
| 11018 | AASDHPPT | 0.22 | 0.029 | 0.36 | $1.6×10^{-4}$ |
| 11019 | CX3CL1 | -1.48 | 0.029 | 0.27 | 0.744 |
| 11020 | H2AC8 | 0.83 | 0.029 | 1.05 | 0.006 |
| 11021 | ATP7A | -0.27 | 0.029 | -0.43 | 0.016 |
| 11022 | ENSG00000271851.1 | 0.65 | 0.029 | 0.72 | 0.046 |
| 11023 | MOSMO | -0.48 | 0.029 | -0.03 | 0.817 |
| 11024 | CFP | 1.08 | 0.029 | 2.14 | 0.02 |
| 11025 | RANP1 | 1.12 | 0.029 | 1.04 | 0.056 |
| 11026 | DBR1 | 0.32 | 0.029 | 0.30 | 0.013 |
| 11027 | PIK3AP1 | -3.09 | 0.029 | -0.42 | 0.654 |
| 11028 | RRAGC | -0.26 | 0.029 | -0.11 | 0.11 |
| 11029 | LINC02033 | -1.68 | 0.029 | -0.34 | 0.737 |
| 11030 | ZBTB17 | 0.37 | 0.029 | 0.58 | $7.5×10^{-5}$ |
| 11031 | PROSER1 | -0.41 | 0.029 | -0.20 | 0.078 |
| 11032 | ZPBP2 | 0.70 | 0.029 | 0.81 | 0.225 |
| 11033 | GGCTP1 | 1.24 | 0.029 | 0.60 | 0.568 |
| 11034 | HTR3E | -1.92 | 0.029 | -0.38 | 0.535 |
| 11035 | DNAH10 | 0.82 | 0.029 | 0.44 | 0.127 |
| 11036 | ENSG00000233834.7 | 1.32 | 0.029 | 1.31 | 0.146 |
| 11037 | RAPGEF1 | -0.41 | 0.029 | -0.79 | $3.0×10^{-6}$ |
| 11038 | ISOC1 | 0.34 | 0.029 | 0.52 | $1.9×10^{-4}$ |
| 11039 | LINC00511 | -0.52 | 0.029 | -0.30 | 0.145 |
| 11040 | ENSG00000228434.1 | -0.62 | 0.029 | -0.19 | 0.578 |
| 11041 | LINC01445 | -1.13 | 0.029 | -0.58 | 0.554 |
| 11042 | ATG2A | -0.57 | 0.03 | -0.28 | 0.001 |
| 11043 | ENSG00000278000.1 | 1.03 | 0.03 | 1.41 | 0.073 |
| 11044 | MYRIP | 1.16 | 0.03 | 1.06 | 0.013 |
| 11045 | MYL6P2 | 1.03 | 0.03 | 1.62 | 0.01 |
| 11046 | ENSG00000233099.1 | 1.34 | 0.03 | 2.58 | 0.007 |
| 11047 | RGS7 | -1.13 | 0.03 | -1.70 | $2.5×10^{-7}$ |

| Rank | Gene identifier | Versus all log2FC | Versus all q value | Versus healthy log2FC | Versus healthy q value |
|---|---|---|---|---|---|
| 11048 | ENSG00000273076.1 | -1.46 | 0.03 | -0.81 | 0.289 |
| 11049 | KRT18P22 | -1.61 | 0.03 | -0.46 | 0.391 |
| 11050 | KBTBD8 | 0.94 | 0.03 | 1.88 | $1.3×10^{-5}$ |
| 11051 | ENSG00000288992.1 | -1.13 | 0.03 | -0.32 | 0.652 |
| 11052 | SLC11A1 | 0.93 | 0.03 | 0.39 | 0.433 |
| 11053 | GOSR2-DT | 1.16 | 0.03 | 1.66 | 0.049 |
| 11054 | GIMAP1 | -1.75 | 0.03 | -0.35 | 0.753 |
| 11055 | ZNF510 | -0.34 | 0.03 | -0.45 | 0.002 |
| 11056 | ELMO2 | -0.80 | 0.03 | -0.26 | 0.001 |
| 11057 | RASGRF1 | 1.14 | 0.03 | 0.65 | 0.338 |
| 11058 | RPS6P25 | 1.00 | 0.03 | 1.34 | 0.063 |
| 11059 | ENSG00000231970.1 | 1.06 | 0.03 | 1.32 | 0.072 |
| 11060 | ENSG00000276916.1 | -1.06 | 0.03 | -0.20 | 0.843 |
| 11061 | GGA3 | -0.23 | 0.03 | -0.02 | 0.839 |
| 11062 | FOXP4 | 0.30 | 0.03 | 0.50 | $2.4×10^{-4}$ |
| 11063 | CCL4L2 | -2.05 | 0.03 | -0.26 | 0.681 |
| 11064 | NUDT16L1 | 0.44 | 0.03 | 0.12 | 0.296 |
| 11065 | SEPTIN6 | -0.96 | 0.03 | -0.44 | $1.9×10^{-4}$ |
| 11066 | ENSG00000287513.1 | 1.31 | 0.03 | 1.95 | 0.027 |
| 11067 | UBQLN4 | 0.34 | 0.03 | 0.28 | 0.005 |
| 11068 | ENSG00000270055.1 | 0.40 | 0.03 | 0.48 | 0.01 |
| 11069 | P2RY14 | 1.36 | 0.03 | 0.52 | 0.649 |
| 11070 | RPL7P23 | 1.01 | 0.03 | 1.34 | 0.025 |
| 11071 | ENSG00000234997.3 | 1.19 | 0.03 | 1.48 | 0.09 |
| 11072 | MAG | 1.36 | 0.03 | 1.82 | 0.044 |
| 11073 | CCDC197 | 1.27 | 0.03 | 1.74 | 0.067 |
| 11074 | ENSG00000284512.1 | 1.39 | 0.03 | 2.89 | $8.7×10^{-4}$ |
| 11075 | SCRT1 | -1.73 | 0.03 | -0.72 | 0.41 |
| 11076 | TTC30A | -0.41 | 0.03 | -0.44 | 0.006 |
| 11077 | ENSG00000288795.1 | 1.19 | 0.03 | 0.30 | 0.755 |
| 11078 | PCTP | 0.40 | 0.03 | 0.43 | $5.7×10^{-4}$ |
| 11079 | DNHD1 | -0.52 | 0.03 | 0.21 | 0.18 |
| 11080 | LRIG2-DT | 0.77 | 0.03 | 0.83 | 0.079 |
| 11081 | FGF20 | -2.10 | 0.03 | 0.47 | 0.537 |
| 11082 | RNU6-520P | 0.78 | 0.03 | 0.91 | 0.222 |
| 11083 | GPR150 | 0.92 | 0.03 | 1.26 | 0.003 |
| 11084 | CASTOR3 | 0.56 | 0.03 | 0.41 | 0.015 |
| 11085 | DUSP2 | 1.32 | 0.03 | 1.81 | 0.026 |
| 11086 | ENSG00000225721.5 | 1.15 | 0.03 | 1.47 | 0.09 |
| 11087 | MRTFB | -0.62 | 0.03 | -1.02 | $2.7×10^{-4}$ |
| 11088 | PI3 | -1.73 | 0.03 | -0.10 | 0.881 |
| 11089 | RFT1 | -0.24 | 0.03 | -0.16 | 0.139 |
| 11090 | ENSG00000256258.1 | 1.28 | 0.03 | 0.35 | 0.663 |
| 11091 | RUFY4 | -1.91 | 0.03 | -0.15 | 0.806 |
| 11092 | ENSG00000268614.1 | -1.58 | 0.03 | -1.57 | 0.105 |
| 11093 | ENSG00000279144.1 | -1.22 | 0.03 | -0.39 | 0.692 |
| 11094 | ENSG00000254692.1 | 2.37 | 0.03 | 3.92 | 0.11 |
| 11095 | ENSG00000253424.1 | -1.13 | 0.03 | -1.29 | 0.089 |
| 11096 | ZNF273 | -0.50 | 0.03 | -0.25 | 0.155 |
| 11097 | SKI | -0.45 | 0.03 | -0.80 | $2.3×10^{-6}$ |

| Rank | Gene identifier | Versus all log2FC | Versus all q value | Versus healthy log2FC | Versus healthy q value |
| --- | --- | --- | --- | --- | --- |
| 11098 | MPP3 | -0.29 | 0.03 | -0.18 | 0.231 |
| 11099 | SLFN12 | -1.16 | 0.03 | -0.08 | 0.678 |
| 11100 | IQCH | -0.71 | 0.03 | -0.97 | 0.028 |
| 11101 | ENSG00000278592.1 | -1.26 | 0.03 | -1.91 | 0.016 |
| 11102 | LINC00322 | 1.29 | 0.03 | 1.91 | 0.023 |
| 11103 | SNRPB | -0.36 | 0.03 | -0.20 | 0.033 |
| 11104 | TXN2 | 0.28 | 0.03 | -0.04 | 0.739 |
| 11105 | SSBP4 | 0.49 | 0.03 | -0.01 | 0.921 |
| 11106 | IKBKB-DT | 1.33 | 0.03 | 1.95 | 0.008 |
| 11107 | IPO4 | 0.43 | 0.03 | -0.00 | 0.999 |
| 11108 | EIF3A | -0.40 | 0.03 | -0.59 | $1.3×10^{-5}$ |
| 11109 | ENSG00000234694.2 | 1.00 | 0.03 | 1.25 | 0.108 |
| 11110 | LINC02328 | -0.89 | 0.031 | -0.46 | 0.515 |
| 11111 | CDC37L1 | -0.37 | 0.031 | -0.65 | $4.9×10^{-5}$ |
| 11112 | ENSG00000286468.1 | -1.97 | 0.031 | -0.15 | 0.806 |
| 11113 | SLC26A4 | -0.88 | 0.031 | 0.01 | 0.981 |
| 11114 | VPS26C | -0.30 | 0.031 | -0.36 | $3.7×10^{-4}$ |
| 11115 | MIR31HG | -0.39 | 0.031 | -0.46 | 0.004 |
| 11116 | TNFSF8 | -2.04 | 0.031 | -0.00 | 0.999 |
| 11117 | LDLRAD3 | -0.32 | 0.031 | -0.18 | 0.221 |
| 11118 | ENSG00000257181.1 | -1.14 | 0.031 | -1.03 | 0.254 |
| 11119 | PIGG | -0.46 | 0.031 | -0.18 | 0.011 |
| 11120 | DMAC2L | -0.29 | 0.031 | -0.34 | 0.012 |
| 11121 | HERC1 | -0.54 | 0.031 | -1.05 | $1.6×10^{-4}$ |
| 11122 | MIR4307HG | 1.17 | 0.031 | 1.34 | 0.099 |
| 11123 | HCRTR1 | 1.21 | 0.031 | 1.63 | 0.042 |
| 11124 | MPRIP | 0.31 | 0.031 | -0.02 | 0.788 |
| 11125 | AKTIP | 0.49 | 0.031 | -0.02 | 0.869 |
| 11126 | SRCIN1 | 1.11 | 0.031 | 1.50 | 0.009 |
| 11127 | SLC25A51P4 | 0.63 | 0.031 | -0.13 | 0.733 |
| 11128 | HMOX1 | -1.08 | 0.031 | -0.68 | 0.005 |
| 11129 | PPP2R2C | -1.08 | 0.031 | -1.54 | 0.011 |
| 11130 | ENSG00000277511.1 | 1.19 | 0.031 | 1.79 | $2.8×10^{-4}$ |
| 11131 | ENSG00000260495.1 | 1.02 | 0.031 | 0.98 | 0.114 |
| 11132 | MAPK9 | -0.17 | 0.031 | -0.20 | 0.007 |
| 11133 | SLC35E1 | 0.25 | 0.031 | 0.02 | 0.806 |
| 11134 | LINC02904 | 0.79 | 0.031 | 1.31 | $1.6×10^{-5}$ |
| 11135 | COLEC10 | -1.40 | 0.031 | -0.49 | 0.5 |
| 11136 | NRROS | 0.67 | 0.031 | 0.78 | $3.2×10^{-4}$ |
| 11137 | ADH1C | -1.35 | 0.031 | -0.83 | 0.47 |
| 11138 | KAT2B | -0.47 | 0.031 | -0.60 | $3.2×10^{-4}$ |
| 11139 | TVP23C-CDRT4 | -0.55 | 0.031 | -0.14 | 0.37 |
| 11140 | ING3 | -0.50 | 0.031 | -0.21 | 0.182 |
| 11141 | ZNF570 | 0.30 | 0.031 | 0.05 | 0.7 |
| 11142 | ATP6V0A2 | -0.35 | 0.031 | 0.03 | 0.816 |
| 11143 | CEP19 | 0.35 | 0.031 | 0.12 | 0.375 |
| 11144 | ACE2 | -1.28 | 0.031 | -1.40 | 0.056 |
| 11145 | RCAN3AS | 1.05 | 0.031 | 1.06 | 0.243 |
| 11146 | RN7SL381P | -1.16 | 0.031 | -1.20 | 0.164 |
| 11147 | GINS4 | 0.54 | 0.031 | 0.12 | 0.52 |

| Rank | Gene identifier | Versus all log2FC | Versus all q value | Versus healthy log2FC | Versus healthy q value |
| --- | --- | --- | --- | --- | --- |
| 11148 | SPATA6 | -0.75 | 0.031 | -1.34 | $6.3×10^{-6}$ |
| 11149 | PCYT2 | 0.66 | 0.031 | -0.18 | 0.081 |
| 11150 | FAM193B | -0.20 | 0.031 | -0.14 | 0.175 |
| 11151 | LRRC8A | -0.35 | 0.031 | -0.66 | $4.0×10^{-7}$ |
| 11152 | ERV3-1 | -0.27 | 0.031 | -0.19 | 0.174 |
| 11153 | ZNF212 | -0.28 | 0.031 | 0.00 | 0.989 |
| 11154 | SEC61G-DT | 1.07 | 0.031 | 0.21 | 0.7 |
| 11155 | RASSF3 | 0.30 | 0.031 | 0.45 | $9.1×10^{-4}$ |
| 11156 | RPL36AP54 | 1.14 | 0.031 | 1.83 | 0.006 |
| 11157 | ENSG00000286285.1 | -1.40 | 0.031 | -0.46 | 0.67 |
| 11158 | MINAR2 | 1.00 | 0.031 | 1.32 | 0.043 |
| 11159 | HOXB3 | -0.46 | 0.031 | -0.30 | 0.014 |
| 11160 | ENSG00000286997.1 | 1.13 | 0.031 | 0.78 | 0.315 |
| 11161 | GNAL | 0.96 | 0.031 | 1.04 | 0.009 |
| 11162 | BCRP8 | 1.13 | 0.032 | 1.46 | 0.07 |
| 11163 | ASAH2 | 0.97 | 0.032 | 2.49 | 0.001 |
| 11164 | MRPS17P1 | 1.18 | 0.032 | 1.82 | 0.027 |
| 11165 | FAM225B | 0.69 | 0.032 | 0.49 | 0.073 |
| 11166 | HMOX2 | 0.28 | 0.032 | 0.11 | 0.307 |
| 11167 | PCARE | 1.17 | 0.032 | 1.62 | 0.091 |
| 11168 | ENSG00000256533.1 | 1.27 | 0.032 | 1.12 | 0.325 |
| 11169 | ENSG00000273343.1 | 1.13 | 0.032 | 1.35 | 0.082 |
| 11170 | GNG2 | 0.35 | 0.032 | 0.02 | 0.84 |
| 11171 | ENSG00000279662.1 | -0.91 | 0.032 | -0.10 | 0.873 |
| 11172 | ZNF260 | -0.37 | 0.032 | -0.26 | 0.039 |
| 11173 | RAD51 | -0.62 | 0.032 | -1.09 | $2.6×10^{-6}$ |
| 11174 | PPP5D1P | 0.54 | 0.032 | 0.40 | 0.203 |
| 11175 | RSPH14 | 1.16 | 0.032 | 0.50 | 0.637 |
| 11176 | JAK1 | -0.19 | 0.032 | -0.30 | $4.1×10^{-4}$ |
| 11177 | CPLX4 | 1.33 | 0.032 | 1.56 | 0.145 |
| 11178 | ENSG00000241352.3 | 1.02 | 0.032 | 1.83 | 0.004 |
| 11179 | MTM1 | -0.19 | 0.032 | -0.15 | 0.239 |
| 11180 | PYCARD | -0.91 | 0.032 | -0.74 | $1.8×10^{-4}$ |
| 11181 | PGBD5 | -1.40 | 0.032 | -0.78 | 0.251 |
| 11182 | ENSG00000286112.1 | 0.93 | 0.032 | 1.08 | 0.083 |
| 11183 | LINC02763 | 1.20 | 0.032 | 1.77 | 0.045 |
| 11184 | ENSG00000286909.1 | 1.35 | 0.032 | 2.33 | 0.001 |
| 11185 | NPM1P27 | -1.20 | 0.032 | -2.11 | 0.002 |
| 11186 | ENSG00000289589.1 | 1.22 | 0.032 | 1.65 | 0.002 |
| 11187 | ENSG00000286833.2 | 1.10 | 0.032 | 1.66 | 0.024 |
| 11188 | C10ORF90 | 0.59 | 0.032 | 1.24 | $4.7×10^{-4}$ |
| 11189 | CLEC1A | 1.36 | 0.032 | 2.31 | 0.001 |
| 11190 | CRABP2 | 0.54 | 0.032 | 0.04 | 0.748 |
| 11191 | CCNB3 | -1.34 | 0.032 | -1.14 | 0.113 |
| 11192 | REL | -0.76 | 0.032 | -0.02 | 0.962 |
| 11193 | SLFN11 | -0.63 | 0.032 | -0.12 | 0.268 |
| 11194 | GORASP1 | 0.32 | 0.032 | 0.42 | $2.4×10^{-4}$ |
| 11195 | B3GAT1 | -1.75 | 0.032 | -0.60 | 0.369 |
| 11196 | NCOA7 | -0.82 | 0.032 | 0.01 | 0.949 |
| 11197 | LINC01562 | 1.19 | 0.032 | 0.56 | 0.306 |

| Rank | Gene identifier | Versus all log2FC | Versus all q value | Versus healthy log2FC | Versus healthy q value |
|---|---|---|---|---|---|
| 11198 | DAAM1 | -0.58 | 0.032 | -0.26 | 0.096 |
| 11199 | CAPNS2 | -1.27 | 0.032 | -0.26 | 0.743 |
| 11200 | NUP43 | -0.27 | 0.032 | -0.57 | $1.1×10^{-4}$ |
| 11201 | CAMK1 | 0.66 | 0.032 | -0.02 | 0.908 |
| 11202 | PARL | -0.18 | 0.032 | -0.18 | 0.029 |
| 11203 | LINC01293 | 1.47 | 0.032 | 1.44 | 0.063 |
| 11204 | RASSF7 | -0.74 | 0.032 | -0.57 | 0.017 |
| 11205 | ENSG00000251034.2 | -1.22 | 0.032 | -1.31 | 0.038 |
| 11206 | ENSG00000262413.1 | 0.83 | 0.032 | 1.89 | 0.015 |
| 11207 | ENSG00000258830.1 | -2.43 | 0.032 | 0.10 | 0.949 |
| 11208 | PTRH2 | 0.39 | 0.032 | 0.69 | 0.002 |
| 11209 | GREP1 | 1.45 | 0.032 | 1.79 | 0.1 |
| 11210 | ERICH5 | -1.45 | 0.032 | 0.15 | 0.907 |
| 11211 | ENSG00000248583.1 | 1.41 | 0.032 | 2.23 | 0.021 |
| 11212 | LINC01091 | 0.66 | 0.032 | 1.04 | 0.002 |
| 11213 | ENSG00000273416.1 | 0.99 | 0.032 | 0.46 | 0.416 |
| 11214 | ENSG00000288541.1 | -1.16 | 0.032 | -0.70 | 0.477 |
| 11215 | SRR | -0.51 | 0.032 | -0.62 | $6.7×10^{-4}$ |
| 11216 | ENSG00000267698.2 | 1.31 | 0.032 | 1.11 | 0.276 |
| 11217 | DNM3 | -1.04 | 0.032 | -1.96 | $1.4×10^{-6}$ |
| 11218 | TBC1D1 | -0.43 | 0.032 | -0.38 | $1.7×10^{-4}$ |
| 11219 | NT5C3A | -1.38 | 0.032 | -0.14 | 0.103 |
| 11220 | SLC12A8 | 0.64 | 0.033 | 0.65 | $4.6×10^{-4}$ |
| 11221 | ENSG00000257322.7 | 1.26 | 0.033 | 2.28 | 0.008 |
| 11222 | ENSG00000272812.1 | 0.68 | 0.033 | 1.20 | 0.008 |
| 11223 | C4ORF54 | -1.41 | 0.033 | 0.20 | 0.786 |
| 11224 | CDKN2D | 0.41 | 0.033 | 0.63 | $4.5×10^{-4}$ |
| 11225 | SOX13 | 0.49 | 0.033 | 0.57 | $4.5×10^{-4}$ |
| 11226 | CCDC38 | 1.22 | 0.033 | 1.93 | 0.023 |
| 11227 | ABCA3 | 0.90 | 0.033 | 0.13 | 0.703 |
| 11228 | MESP1 | 0.71 | 0.033 | 0.53 | 0.165 |
| 11229 | STK32B | -0.81 | 0.033 | -1.05 | $4.1×10^{-6}$ |
| 11230 | ENSG00000227698.1 | 1.34 | 0.033 | 2.04 | 0.043 |
| 11231 | ENSG00000287101.1 | -2.26 | 0.033 | 0.48 | 0.566 |
| 11232 | SMG1P5 | -0.57 | 0.033 | -0.35 | 0.132 |
| 11233 | CSAG2 | -2.67 | 0.033 | -0.19 | 0.755 |
| 11234 | E2F5 | -0.50 | 0.033 | -0.19 | 0.507 |
| 11235 | JTB | 0.24 | 0.033 | -0.03 | 0.845 |
| 11236 | ENSG00000223947.1 | 1.14 | 0.033 | 2.02 | 0.009 |
| 11237 | TP53I13 | 0.35 | 0.033 | 0.04 | 0.806 |
| 11238 | JAKMIP1 | -1.31 | 0.033 | -0.15 | 0.806 |
| 11239 | GORAB | -0.53 | 0.033 | -0.18 | 0.094 |
| 11240 | PPIAP54 | 1.09 | 0.033 | 2.35 | $9.5×10^{-4}$ |
| 11241 | MAST4-AS1 | 1.09 | 0.033 | 0.41 | 0.495 |
| 11242 | ENSG00000261051.1 | 1.22 | 0.033 | 0.68 | 0.415 |
| 11243 | ENSG00000278077.1 | 0.98 | 0.033 | 0.60 | 0.548 |
| 11244 | ZNF551 | -0.34 | 0.033 | -0.13 | 0.503 |
| 11245 | ENSG00000167774.2 | 1.20 | 0.033 | 0.40 | 0.304 |
| 11246 | PRDX1 | 0.21 | 0.033 | 0.04 | 0.691 |
| 11247 | GCNT3 | 0.55 | 0.033 | 0.13 | 0.523 |

| Rank | Gene identifier | Versus all log2FC | Versus all q value | Versus healthy log2FC | Versus healthy q value |
| --- | --- | --- | --- | --- | --- |
| 11248 | LINC01772 | 0.49 | 0.033 | 0.79 | 0.013 |
| 11249 | UBXN2B | -0.33 | 0.033 | -0.58 | 0.001 |
| 11250 | ENSG00000272710.2 | 1.03 | 0.033 | 1.07 | 0.115 |
| 11251 | SSH1 | -0.38 | 0.033 | -0.28 | 0.005 |
| 11252 | PARP14 | -1.90 | 0.033 | -0.70 | $2.0×10^{-4}$ |
| 11253 | DNTTIP1 | 0.22 | 0.033 | 0.30 | 0.012 |
| 11254 | FAM8A1 | 0.43 | 0.033 | 0.18 | 0.075 |
| 11255 | ENSG00000232359.1 | -1.38 | 0.034 | -0.28 | 0.742 |
| 11256 | ENSG00000287808.1 | 0.80 | 0.034 | 1.18 | 0.029 |
| 11257 | ENSG00000259869.2 | -1.21 | 0.034 | -0.66 | 0.471 |
| 11258 | LGALS1 | 0.23 | 0.034 | 0.14 | 0.142 |
| 11259 | LRRC10B | -1.54 | 0.034 | -0.14 | 0.908 |
| 11260 | PEX11G | 0.63 | 0.034 | -0.01 | 0.966 |
| 11261 | ENSG00000273711.2 | 1.15 | 0.034 | 1.21 | 0.102 |
| 11262 | ENSG00000227619.3 | 1.31 | 0.034 | 2.12 | 0.012 |
| 11263 | KBTBD7 | 0.41 | 0.034 | -0.06 | 0.732 |
| 11264 | TOMM20P2 | -1.82 | 0.034 | -0.00 | 0.997 |
| 11265 | ZBTB41 | -0.20 | 0.034 | -0.36 | 0.006 |
| 11266 | LINC01359 | -1.48 | 0.034 | 0.58 | 0.485 |
| 11267 | ENSG00000287647.1 | 1.21 | 0.034 | 1.98 | 0.011 |
| 11268 | RPS2P17 | 0.53 | 0.034 | 0.74 | 0.121 |
| 11269 | PSG6 | 0.91 | 0.034 | 1.35 | 0.008 |
| 11270 | MPDU1 | 0.17 | 0.034 | 0.15 | 0.127 |
| 11271 | COQ10B | -0.43 | 0.034 | -0.05 | 0.689 |
| 11272 | PA2G4P4 | 1.17 | 0.034 | 1.43 | 0.031 |
| 11273 | TERF2 | -0.21 | 0.034 | -0.00 | 0.979 |
| 11274 | CD1D | 1.30 | 0.034 | 2.14 | 0.011 |
| 11275 | C20ORF144 | 1.01 | 0.034 | 0.99 | 0.068 |
| 11276 | PADI1 | 1.23 | 0.034 | 1.88 | 0.019 |
| 11277 | ZNF335 | 0.17 | 0.034 | 0.21 | 0.019 |
| 11278 | SRRT | 0.18 | 0.034 | 0.18 | 0.034 |
| 11279 | PIGX | 0.36 | 0.034 | -0.08 | 0.468 |
| 11280 | PPP1R21-DT | 0.93 | 0.034 | 1.53 | 0.049 |
| 11281 | EXPH5 | 0.59 | 0.034 | 0.89 | 0.016 |
| 11282 | PSMA6P3 | 1.20 | 0.034 | 0.68 | 0.391 |
| 11283 | ENSG00000286747.1 | 1.17 | 0.034 | 1.63 | 0.065 |
| 11284 | ENSG00000258875.6 | -0.80 | 0.034 | -0.53 | 0.234 |
| 11285 | ENSG00000233654.2 | 0.51 | 0.034 | 0.47 | 0.173 |
| 11286 | LINC02528 | -2.63 | 0.034 | -0.23 | 0.74 |
| 11287 | RPH3A | -2.37 | 0.034 | -0.04 | 0.961 |
| 11288 | ENSG00000280321.1 | 1.24 | 0.034 | 2.19 | 0.001 |
| 11289 | PTP4A3 | 1.09 | 0.034 | 0.20 | 0.318 |
| 11290 | TRIM5 | -1.21 | 0.034 | -0.20 | 0.069 |
| 11291 | LRRK2 | -0.65 | 0.034 | -1.27 | $2.8×10^{-5}$ |
| 11292 | ENSG00000226087.3 | 1.37 | 0.034 | 1.34 | 0.225 |
| 11293 | P3H2-AS1 | 1.21 | 0.034 | 2.38 | 0.013 |
| 11294 | VKORC1 | 0.46 | 0.034 | 0.26 | 0.01 |
| 11295 | EEF1G | 0.33 | 0.034 | 0.03 | 0.77 |
| 11296 | HAUS6 | -0.27 | 0.034 | -0.54 | $1.7×10^{-4}$ |
| 11297 | SNU13 | 0.27 | 0.034 | 0.31 | 0.003 |

| Rank | Gene identifier | Versus all log2FC | Versus all q value | Versus healthy log2FC | Versus healthy q value |
| --- | --- | --- | --- | --- | --- |
| 11298 | PRKCZ | 0.96 | 0.034 | 0.48 | 0.022 |
| 11299 | CLNS1A | -0.20 | 0.034 | -0.33 | 0.001 |
| 11300 | ENSG00000223343.1 | 1.09 | 0.034 | 1.04 | 0.184 |
| 11301 | RPS19 | 0.31 | 0.034 | 0.18 | 0.176 |
| 11302 | TSTD2 | -0.37 | 0.034 | 0.08 | 0.542 |
| 11303 | PIEZO2 | 1.33 | 0.034 | 1.30 | 0.307 |
| 11304 | ENSG00000271967.1 | 1.22 | 0.034 | 0.92 | 0.331 |
| 11305 | ADGRE1 | -1.91 | 0.034 | -1.12 | 0.156 |
| 11306 | NNMT | -0.64 | 0.034 | -0.04 | 0.818 |
| 11307 | ENSG00000223886.3 | 0.59 | 0.034 | 0.64 | 0.167 |
| 11308 | ENSG00000235782.1 | 0.94 | 0.034 | 1.28 | $7.8×10^{-4}$ |
| 11309 | EPPK1 | 1.31 | 0.034 | 1.50 | 0.055 |
| 11310 | ANK3 | -0.90 | 0.034 | -1.62 | $7.4×10^{-6}$ |
| 11311 | KLF9 | -0.33 | 0.034 | -0.21 | 0.056 |
| 11312 | ERI1 | -0.37 | 0.034 | -0.51 | $7.6×10^{-4}$ |
| 11313 | PQBP1 | 0.15 | 0.035 | 0.12 | 0.193 |
| 11314 | DPPA3P1 | 0.89 | 0.035 | 1.14 | 0.048 |
| 11315 | ENSG00000267199.1 | 0.62 | 0.035 | 0.31 | 0.433 |
| 11316 | ZDHHC9 | -0.27 | 0.035 | -0.20 | 0.011 |
| 11317 | SELENOM | 0.25 | 0.035 | 0.34 | 0.023 |
| 11318 | PEX11A | 0.60 | 0.035 | 0.14 | 0.199 |
| 11319 | ENSG00000215023.2 | -1.73 | 0.035 | 0.42 | 0.518 |
| 11320 | ENSG00000244398.1 | 0.30 | 0.035 | 0.61 | 0.01 |
| 11321 | ENSG00000213963.6 | -0.82 | 0.035 | -1.32 | $1.3×10^{-5}$ |
| 11322 | ENSG00000286181.1 | 1.10 | 0.035 | 2.38 | 0.007 |
| 11323 | NBPF8 | -0.23 | 0.035 | -0.18 | 0.187 |
| 11324 | NALF1 | -1.00 | 0.035 | -1.69 | $5.3×10^{-5}$ |
| 11325 | RBX1 | -0.24 | 0.035 | -0.12 | 0.196 |
| 11326 | PTTG1IP | 0.24 | 0.035 | 0.25 | 0.003 |
| 11327 | PYCR1 | 0.81 | 0.035 | -0.13 | 0.64 |
| 11328 | PTGR2 | -0.26 | 0.035 | -0.42 | 0.002 |
| 11329 | LINC02716 | 1.24 | 0.035 | 0.99 | 0.288 |
| 11330 | CARF | -0.49 | 0.035 | -0.64 | 0.033 |
| 11331 | SPATA25 | 0.95 | 0.035 | 2.80 | $3.5×10^{-4}$ |
| 11332 | DACT3-AS1 | 1.01 | 0.035 | 1.18 | 0.08 |
| 11333 | ENSG00000273035.1 | -1.14 | 0.035 | -1.16 | 0.167 |
| 11334 | ARMH4 | 0.56 | 0.035 | 0.06 | 0.758 |
| 11335 | RPS6KA5 | -0.55 | 0.035 | -0.10 | 0.663 |
| 11336 | ENSG00000276863.1 | 0.93 | 0.035 | 0.90 | 0.201 |
| 11337 | ERCC6 | -0.37 | 0.035 | -0.19 | 0.242 |
| 11338 | NOX4 | -1.27 | 0.035 | -1.71 | 0.015 |
| 11339 | CSAG3 | -2.76 | 0.035 | -0.19 | 0.755 |
| 11340 | RPL23AP1 | 1.36 | 0.035 | 0.45 | 0.119 |
| 11341 | NDST1-AS1 | 1.12 | 0.035 | 1.49 | 0.059 |
| 11342 | NLRP6 | 1.15 | 0.035 | 1.70 | 0.052 |
| 11343 | ENSG00000254352.1 | -1.23 | 0.035 | -0.35 | 0.712 |
| 11344 | RNF170 | -0.46 | 0.035 | -0.76 | $1.1×10^{-5}$ |
| 11345 | C6ORF89 | 0.29 | 0.035 | 0.01 | 0.916 |
| 11346 | ADAM19 | -0.85 | 0.035 | -0.30 | 0.057 |
| 11347 | ANXA3 | 0.73 | 0.035 | 0.50 | 0.285 |

| Rank | Gene identifier | Versus all log2FC | Versus all q value | Versus healthy log2FC | Versus healthy q value |
|---|---|---|---|---|---|
| 11348 | FOXK2 | -0.24 | 0.035 | -0.24 | 0.003 |
| 11349 | FABP5P3 | 1.27 | 0.035 | 1.42 | 0.082 |
| 11350 | YWHAG | -0.36 | 0.035 | -0.17 | 0.18 |
| 11351 | PLP2 | 0.31 | 0.035 | 0.16 | 0.108 |
| 11352 | ENSG00000233862.8 | 1.20 | 0.035 | 2.04 | 0.014 |
| 11353 | LIX1-AS1 | -1.11 | 0.035 | -0.05 | 0.962 |
| 11354 | SLC25A22 | -0.34 | 0.035 | -0.18 | 0.204 |
| 11355 | ZC3HAV1L | 0.41 | 0.035 | 0.51 | 0.006 |
| 11356 | EBF2 | -0.70 | 0.035 | -1.05 | $6.7×10^{-4}$ |
| 11357 | BCL2A1 | 1.52 | 0.035 | 3.86 | 0.001 |
| 11358 | ENSG00000288903.1 | 1.30 | 0.035 | 1.19 | 0.212 |
| 11359 | ZNF807P | -1.24 | 0.035 | -2.02 | 0.012 |
| 11360 | ENSG00000236213.3 | 1.74 | 0.035 | 1.99 | 0.036 |
| 11361 | RPS20P9 | -1.09 | 0.035 | -1.22 | 0.078 |
| 11362 | SNCG | 0.69 | 0.035 | 0.40 | 0.025 |
| 11363 | CSF2 | -1.40 | 0.035 | -0.82 | 0.218 |
| 11364 | UPK2 | 1.33 | 0.035 | 1.98 | 0.033 |
| 11365 | RIBC1 | -0.92 | 0.035 | -1.81 | $6.6×10^{-5}$ |
| 11366 | STMP1 | 0.32 | 0.035 | 0.04 | 0.682 |
| 11367 | HSD17B7 | 0.36 | 0.035 | 0.05 | 0.703 |
| 11368 | ENSG00000225450.1 | -1.58 | 0.035 | 0.69 | 0.461 |
| 11369 | MLLT6 | -0.57 | 0.035 | -0.32 | 0.013 |
| 11370 | EMILIN1 | 0.62 | 0.035 | 0.25 | 0.015 |
| 11371 | PDCD4-AS1 | 0.49 | 0.035 | 1.03 | $6.0×10^{-4}$ |
| 11372 | ENSG00000277654.6 | -0.63 | 0.035 | -0.94 | 0.008 |
| 11373 | ARLNC1 | -1.36 | 0.035 | -0.23 | 0.837 |
| 11374 | ETFB | 0.37 | 0.035 | -0.02 | 0.878 |
| 11375 | LINC02809 | 1.43 | 0.035 | 1.70 | 0.049 |
| 11376 | ENSG00000287657.1 | 1.15 | 0.036 | 1.88 | 0.007 |
| 11377 | MRPL20-AS1 | -0.30 | 0.036 | -0.28 | 0.017 |
| 11378 | RAB30-DT | -0.34 | 0.036 | 0.03 | 0.906 |
| 11379 | KLHL30-AS1 | 1.77 | 0.036 | 2.03 | 0.005 |
| 11380 | FPGT-TNNI3K | -0.92 | 0.036 | -1.37 | $5.5×10^{-4}$ |
| 11381 | PANCR | 1.29 | 0.036 | 0.22 | 0.831 |
| 11382 | CCDC73 | -1.32 | 0.036 | -0.00 | 0.999 |
| 11383 | LINS1 | 0.34 | 0.036 | 0.54 | 0.002 |
| 11384 | UBE2D1 | -0.37 | 0.036 | -0.06 | 0.715 |
| 11385 | ZNF439 | -0.46 | 0.036 | -0.64 | $5.6×10^{-4}$ |
| 11386 | ENSG00000278876.1 | 1.29 | 0.036 | 2.62 | 0.002 |
| 11387 | TMEM143 | 0.56 | 0.036 | 0.01 | 0.968 |
| 11388 | ZBTB2 | -0.39 | 0.036 | -0.00 | 0.998 |
| 11389 | CISD1 | -0.33 | 0.036 | -0.05 | 0.671 |
| 11390 | LSMEM1 | 1.10 | 0.036 | 2.46 | 0.004 |
| 11391 | DCUN1D3 | 0.21 | 0.036 | 0.29 | 0.002 |
| 11392 | LEPR | -0.38 | 0.036 | -0.64 | $7.9×10^{-5}$ |
| 11393 | MTCO1P40 | 0.52 | 0.036 | 0.34 | 0.376 |
| 11394 | FNDC1 | 0.54 | 0.036 | 0.20 | 0.491 |
| 11395 | KCNC3 | 1.33 | 0.036 | 2.58 | $5.9×10^{-4}$ |
| 11396 | RIPPLY3 | -1.19 | 0.036 | -0.33 | 0.737 |
| 11397 | APOO | 0.31 | 0.036 | 0.01 | 0.928 |

| Rank | Gene identifier | Versus all log2FC | Versus all q value | Versus healthy log2FC | Versus healthy q value |
| --- | --- | --- | --- | --- | --- |
| 11398 | C7ORF25 | 0.61 | 0.036 | 0.40 | 0.084 |
| 11399 | ADGRA3 | 0.52 | 0.036 | 0.06 | 0.656 |
| 11400 | ENSG00000260361.1 | 1.12 | 0.036 | 2.90 | 0.001 |
| 11401 | ZNF257 | -0.73 | 0.036 | -0.56 | 0.053 |
| 11402 | AGO2 | -0.55 | 0.036 | -0.77 | $2.9×10^{-4}$ |
| 11403 | TBXA2R | 0.66 | 0.036 | 0.02 | 0.906 |
| 11404 | SF3B5 | 0.21 | 0.036 | 0.19 | 0.091 |
| 11405 | CHCHD10 | 0.52 | 0.036 | 0.05 | 0.696 |
| 11406 | ENSG00000283563.1 | -1.35 | 0.036 | -0.39 | 0.697 |
| 11407 | MEGF10 | -0.92 | 0.036 | -0.14 | 0.876 |
| 11408 | ENSG00000289564.1 | 0.94 | 0.036 | 1.32 | 0.127 |
| 11409 | GIP | 1.32 | 0.036 | 0.90 | 0.273 |
| 11410 | IDS | 0.26 | 0.036 | 0.07 | 0.585 |
| 11411 | PLEKHH1 | 0.90 | 0.036 | 1.36 | 0.004 |
| 11412 | LEFTY2 | 1.30 | 0.036 | 1.73 | 0.068 |
| 11413 | ENSG00000255730.5 | 1.77 | 0.036 | 2.66 | 0.042 |
| 11414 | RPL27A | 0.18 | 0.036 | 0.11 | 0.269 |
| 11415 | TM6SF1 | -1.44 | 0.036 | -1.41 | 0.14 |
| 11416 | GSKIP | -0.31 | 0.036 | -0.04 | 0.664 |
| 11417 | PSD4 | 0.77 | 0.036 | 0.96 | $6.7×10^{-7}$ |
| 11418 | TCERG1L | 1.05 | 0.036 | 1.57 | 0.021 |
| 11419 | ENSG00000277782.1 | 0.54 | 0.036 | 0.43 | 0.202 |
| 11420 | RHEBP2 | 1.34 | 0.036 | 2.37 | 0.024 |
| 11421 | ENSG00000287514.2 | -2.09 | 0.036 | -0.34 | 0.625 |
| 11422 | WTIP | -0.24 | 0.036 | -0.40 | 0.004 |
| 11423 | ENSG00000261177.1 | 1.31 | 0.036 | 2.65 | $1.8×10^{-4}$ |
| 11424 | HAGLROS | 1.14 | 0.036 | 0.22 | 0.687 |
| 11425 | TATDN2 | -0.26 | 0.036 | -0.42 | $8.4×10^{-5}$ |
| 11426 | SLC43A2 | -0.74 | 0.036 | 0.20 | 0.248 |
| 11427 | SYNPO2L | 1.24 | 0.036 | 0.85 | 0.307 |
| 11428 | UBE2R2-AS1 | 0.97 | 0.036 | 1.11 | 0.035 |
| 11429 | BAD | 0.32 | 0.036 | -0.07 | 0.433 |
| 11430 | FCGR3B | -2.11 | 0.036 | -0.15 | 0.806 |
| 11431 | SP8 | -1.30 | 0.036 | -0.15 | 0.806 |
| 11432 | PCNPP5 | -1.13 | 0.036 | -1.24 | 0.071 |
| 11433 | IL19 | 0.99 | 0.036 | 1.46 | 0.052 |
| 11434 | ENSG00000274723.1 | -1.16 | 0.037 | -1.14 | 0.116 |
| 11435 | ZNF747 | 0.20 | 0.037 | 0.22 | 0.044 |
| 11436 | NTSR1 | -0.53 | 0.037 | -1.11 | $9.7×10^{-8}$ |
| 11437 | ENSG00000251467.1 | 1.07 | 0.037 | 1.23 | 0.142 |
| 11438 | ST6GAL1 | -0.78 | 0.037 | -0.36 | 0.367 |
| 11439 | LINC02068 | -1.88 | 0.037 | -0.27 | 0.786 |
| 11440 | PCDHA1 | 1.15 | 0.037 | 2.18 | 0.006 |
| 11441 | IFI44 | -1.80 | 0.037 | -0.72 | $6.1×10^{-4}$ |
| 11442 | GBA2 | 0.32 | 0.037 | 0.58 | $1.2×10^{-5}$ |
| 11443 | CHST11 | -0.46 | 0.037 | -0.05 | 0.618 |
| 11444 | GREB1L-DT | 1.24 | 0.037 | 1.66 | 0.063 |
| 11445 | PANX2 | 0.48 | 0.037 | 0.45 | 0.21 |
| 11446 | ENSG00000272910.1 | 1.20 | 0.037 | 1.32 | 0.098 |
| 11447 | ASB2 | 1.65 | 0.037 | 1.70 | 0.049 |

| Rank | Gene identifier | Versus all log2FC | Versus all q value | Versus healthy log2FC | Versus healthy q value |
| --- | --- | --- | --- | --- | --- |
| 11448 | ENSG00000257531.2 | 1.16 | 0.037 | 1.60 | 0.027 |
| 11449 | ESPNL | 0.92 | 0.037 | 0.82 | 0.103 |
| 11450 | ADAMTS7P4 | -0.52 | 0.037 | -0.46 | 0.023 |
| 11451 | LINC00265 | -0.41 | 0.037 | -0.13 | 0.553 |
| 11452 | ENSG00000278740.1 | -1.08 | 0.037 | -1.09 | 0.14 |
| 11453 | SLC27A6 | -1.02 | 0.037 | -0.15 | 0.806 |
| 11454 | ENSG00000285805.1 | 1.28 | 0.037 | 0.48 | 0.492 |
| 11455 | LRIF1 | -0.55 | 0.037 | -0.07 | 0.536 |
| 11456 | METTL23 | -0.23 | 0.037 | -0.28 | 0.02 |
| 11457 | ENSG00000272872.1 | -1.23 | 0.037 | -0.15 | 0.806 |
| 11458 | UBE3C | -0.21 | 0.037 | -0.40 | $1.1×10^{-4}$ |
| 11459 | ANP32E | 0.18 | 0.037 | 0.06 | 0.487 |
| 11460 | NPC1 | -0.77 | 0.037 | -0.04 | 0.837 |
| 11461 | TIGD5 | -0.28 | 0.037 | -0.27 | 0.02 |
| 11462 | LINC01018 | -2.01 | 0.037 | -0.21 | 0.806 |
| 11463 | ENSG00000259287.2 | -1.46 | 0.037 | 0.40 | 0.709 |
| 11464 | CCDC78 | -0.60 | 0.037 | -0.85 | 0.004 |
| 11465 | ENSG00000233967.7 | -0.79 | 0.037 | -0.83 | 0.114 |
| 11466 | KCNRG | 1.18 | 0.037 | 0.93 | 0.274 |
| 11467 | SWAP70 | -0.38 | 0.037 | -0.61 | $1.6×10^{-5}$ |
| 11468 | YWHAZP3 | -0.98 | 0.037 | -1.41 | 0.024 |
| 11469 | GFPT2 | -0.50 | 0.037 | 0.04 | 0.659 |
| 11470 | ENSG00000287261.2 | 0.88 | 0.037 | 1.35 | 0.005 |
| 11471 | ENSG00000286030.2 | -1.96 | 0.037 | -0.15 | 0.806 |
| 11472 | CENPI | -0.58 | 0.037 | -1.34 | $5.2×10^{-5}$ |
| 11473 | PLA2G15 | 0.35 | 0.037 | 0.13 | 0.165 |
| 11474 | ENSG00000223837.2 | -1.49 | 0.037 | -1.35 | 0.245 |
| 11475 | SLC26A4-AS1 | -1.59 | 0.037 | 0.11 | 0.806 |
| 11476 | FAM13B-AS1 | 1.22 | 0.037 | 1.07 | 0.128 |
| 11477 | CDADC1 | 0.48 | 0.037 | 0.60 | $5.3×10^{-5}$ |
| 11478 | CHMP7 | -0.17 | 0.037 | -0.29 | 0.004 |
| 11479 | CRISPLD2 | 0.61 | 0.037 | 1.44 | $1.0×10^{-6}$ |
| 11480 | ENSG00000289445.1 | 1.41 | 0.038 | 2.50 | 0.001 |
| 11481 | IL1RAPL1 | -1.54 | 0.038 | -0.93 | 0.255 |
| 11482 | CHORDC1P4 | 1.29 | 0.038 | 2.03 | 0.061 |
| 11483 | TRIM66 | 0.34 | 0.038 | 0.26 | 0.142 |
| 11484 | RBMS3-AS2 | 1.23 | 0.038 | 2.09 | 0.013 |
| 11485 | ENSG00000254319.6 | -1.22 | 0.038 | -0.76 | 0.42 |
| 11486 | TNFSF4 | 0.46 | 0.038 | 0.52 | 0.03 |
| 11487 | ARHGAP35 | -0.39 | 0.038 | -0.63 | $2.5×10^{-6}$ |
| 11488 | ST7 | -0.45 | 0.038 | -0.10 | 0.38 |
| 11489 | ENSG00000237343.1 | 1.24 | 0.038 | 1.76 | 0.045 |
| 11490 | SCARA5 | -0.39 | 0.038 | -0.38 | 0.008 |
| 11491 | ENSG00000289540.1 | 1.27 | 0.038 | 1.40 | 0.105 |
| 11492 | RPL8 | 0.24 | 0.038 | 0.05 | 0.557 |
| 11493 | PEX6 | 0.25 | 0.038 | 0.07 | 0.518 |
| 11494 | SEPSECS | -0.33 | 0.038 | -0.23 | 0.155 |
| 11495 | DMRT2 | 0.82 | 0.038 | 0.76 | 0.115 |
| 11496 | GVQW3 | 0.45 | 0.038 | 0.32 | 0.107 |
| 11497 | KCP | 1.33 | 0.038 | 1.38 | 0.016 |

| Rank | Gene identifier | Versus all log2FC | Versus all q value | Versus healthy log2FC | Versus healthy q value |
| --- | --- | --- | --- | --- | --- |
| 11498 | EMSLR | 0.77 | 0.038 | 1.03 | 0.017 |
| 11499 | STAT1 | -1.38 | 0.038 | -0.29 | 0.112 |
| 11500 | CCNK | -0.36 | 0.038 | 0.07 | 0.481 |
| 11501 | ZNF419 | 0.32 | 0.038 | 0.63 | $1.9×10^{-4}$ |
| 11502 | MAP3K3 | 0.43 | 0.038 | -0.11 | 0.333 |
| 11503 | GPX3 | 0.93 | 0.038 | 1.07 | 0.067 |
| 11504 | CAPNS1 | 0.31 | 0.038 | 0.11 | 0.114 |
| 11505 | ENSG00000273980.1 | 1.33 | 0.038 | 1.46 | 0.083 |
| 11506 | TUFT1 | 0.66 | 0.038 | 1.16 | $2.5×10^{-6}$ |
| 11507 | ENSG00000278206.1 | 1.15 | 0.038 | 2.10 | 0.003 |
| 11508 | MSANTD4 | -0.32 | 0.038 | -0.08 | 0.571 |
| 11509 | RMI2 | -1.00 | 0.038 | -0.57 | 0.001 |
| 11510 | ENSG00000283737.1 | 0.51 | 0.038 | 1.30 | 0.001 |
| 11511 | ENSG00000287213.1 | -1.02 | 0.038 | -0.38 | 0.535 |
| 11512 | ENSG00000289094.1 | -1.23 | 0.038 | -0.73 | 0.535 |
| 11513 | MAFF | 0.82 | 0.038 | 1.69 | $6.7×10^{-7}$ |
| 11514 | HIPK2 | -0.72 | 0.038 | -0.25 | 0.22 |
| 11515 | TMEM8B | 0.53 | 0.038 | 0.01 | 0.955 |
| 11516 | ALG10B | 0.34 | 0.038 | -0.09 | 0.614 |
| 11517 | PSRC1 | -0.51 | 0.038 | -0.87 | $1.0×10^{-4}$ |
| 11518 | DDX60L | -2.02 | 0.038 | -0.65 | $5.6×10^{-5}$ |
| 11519 | CAMTA2-AS1 | 1.15 | 0.038 | 0.33 | 0.695 |
| 11520 | MAFTRR | 1.14 | 0.038 | 1.49 | 0.036 |
| 11521 | CDC42-IT1 | 1.25 | 0.038 | 1.64 | 0.012 |
| 11522 | ALDH3B2 | 1.25 | 0.038 | 2.13 | 0.009 |
| 11523 | ENSG00000176868.3 | 0.90 | 0.038 | 1.00 | 0.038 |
| 11524 | ENSG00000215861.7 | -0.79 | 0.038 | -0.80 | $3.0×10^{-5}$ |
| 11525 | UBD | -2.24 | 0.038 | -0.15 | 0.806 |
| 11526 | TMEM74 | 1.04 | 0.038 | 0.60 | 0.538 |
| 11527 | SHPK | -0.36 | 0.038 | -0.58 | $5.3×10^{-4}$ |
| 11528 | ENSG00000288923.1 | -1.24 | 0.038 | 0.19 | 0.796 |
| 11529 | GID4 | -0.20 | 0.038 | -0.07 | 0.395 |
| 11530 | CKAP2L | -0.50 | 0.038 | -0.80 | $8.6×10^{-5}$ |
| 11531 | ANGEL2 | -0.34 | 0.038 | -0.44 | 0.004 |
| 11532 | RPL35P6 | -1.11 | 0.038 | -1.16 | 0.18 |
| 11533 | SGPP1 | 0.20 | 0.038 | 0.25 | 0.012 |
| 11534 | RPEP3 | 1.03 | 0.038 | 1.61 | 0.023 |
| 11535 | ENSG00000244306.11 | -0.89 | 0.038 | -0.12 | 0.806 |
| 11536 | H2BC5 | 0.59 | 0.038 | 1.33 | $2.1×10^{-6}$ |
| 11537 | TBX2-AS1 | 0.48 | 0.038 | 0.61 | 0.009 |
| 11538 | TPP1 | 0.18 | 0.038 | 0.12 | 0.143 |
| 11539 | OSGIN1 | 0.58 | 0.038 | 0.71 | 0.003 |
| 11540 | IGFL4 | 1.12 | 0.038 | 1.83 | 0.007 |
| 11541 | KRT19P1 | 1.28 | 0.038 | 0.03 | 0.976 |
| 11542 | NFASC | -0.36 | 0.038 | -0.24 | 0.005 |
| 11543 | ACVRL1 | -0.42 | 0.038 | -0.41 | $3.3×10^{-5}$ |
| 11544 | TUBB2BP1 | 1.37 | 0.038 | 2.40 | 0.008 |
| 11545 | PRRX2 | -0.49 | 0.038 | -0.21 | 0.039 |
| 11546 | ENSG00000288979.1 | -1.00 | 0.038 | -0.33 | 0.639 |
| 11547 | ENSG00000285091.1 | 1.23 | 0.039 | 0.76 | 0.333 |

| Rank | Gene identifier | Versus all log2FC | Versus all q value | Versus healthy log2FC | Versus healthy q value |
| --- | --- | --- | --- | --- | --- |
| 11548 | ENSG00000268536.2 | 1.03 | 0.039 | 0.80 | 0.308 |
| 11549 | GAREM1 | -0.48 | 0.039 | -0.22 | 0.157 |
| 11550 | ITPR3 | -0.20 | 0.039 | -0.45 | $2.7×10^{-5}$ |
| 11551 | SOX3 | 1.07 | 0.039 | 1.03 | 0.234 |
| 11552 | ZSCAN25 | -0.21 | 0.039 | -0.11 | 0.433 |
| 11553 | FAM81A | 0.85 | 0.039 | -0.00 | 0.994 |
| 11554 | ENSG00000235813.1 | 1.32 | 0.039 | 2.15 | 0.008 |
| 11555 | DPY19L4 | -0.41 | 0.039 | -0.43 | $5.4×10^{-4}$ |
| 11556 | ENSG00000229582.3 | -1.34 | 0.039 | -1.24 | 0.185 |
| 11557 | OR2AG1 | -1.23 | 0.039 | -0.61 | 0.504 |
| 11558 | ENSG00000256625.1 | -1.34 | 0.039 | 0.78 | 0.312 |
| 11559 | SCN10A | -1.52 | 0.039 | -0.23 | 0.769 |
| 11560 | ENSG00000259969.1 | 1.17 | 0.039 | -0.14 | 0.663 |
| 11561 | ENSG00000271204.1 | -1.32 | 0.039 | -0.51 | 0.654 |
| 11562 | ENSG00000288937.1 | 1.03 | 0.039 | 0.96 | 0.166 |
| 11563 | PKN2-AS1 | -2.05 | 0.039 | -0.75 | 0.311 |
| 11564 | MBOAT1 | -0.83 | 0.039 | -0.87 | $1.4×10^{-4}$ |
| 11565 | GLDN | 0.60 | 0.039 | 0.17 | 0.52 |
| 11566 | CSAG1 | -2.35 | 0.039 | -0.01 | 0.994 |
| 11567 | ENSG00000279453.1 | -0.55 | 0.039 | -0.93 | $2.4×10^{-5}$ |
| 11568 | BTBD2 | -0.29 | 0.039 | -0.58 | $2.8×10^{-6}$ |
| 11569 | EXOSC9 | -0.74 | 0.039 | -0.21 | 0.048 |
| 11570 | UBLCP1 | -0.19 | 0.039 | -0.22 | 0.043 |
| 11571 | ACYP2 | -0.22 | 0.039 | -0.20 | 0.077 |
| 11572 | TMEM192 | 0.38 | 0.039 | 0.41 | $3.1×10^{-5}$ |
| 11573 | CHEK2 | -1.12 | 0.039 | -0.41 | 0.002 |
| 11574 | SMN2 | -0.49 | 0.039 | -0.16 | 0.496 |
| 11575 | ENSG00000286401.1 | 1.11 | 0.039 | 0.79 | 0.265 |
| 11576 | ENSG00000144785.8 | 0.64 | 0.039 | 0.89 | 0.005 |
| 11577 | NPM1P35 | -1.03 | 0.039 | -1.80 | 0.025 |
| 11578 | ENSG00000253105.6 | 1.14 | 0.039 | 1.72 | 0.012 |
| 11579 | LINC00663 | 0.67 | 0.039 | 0.35 | 0.239 |
| 11580 | OTUD1 | 0.55 | 0.039 | 0.99 | $2.3×10^{-6}$ |
| 11581 | PHLDA1 | -0.64 | 0.039 | -0.23 | 0.002 |
| 11582 | ZNF876P | -0.73 | 0.039 | -1.08 | 0.002 |
| 11583 | LINC02199 | 1.13 | 0.039 | 2.09 | 0.001 |
| 11584 | TRABD2A | 0.34 | 0.039 | 0.08 | 0.517 |
| 11585 | ZKSCAN8 | -0.28 | 0.039 | -0.08 | 0.707 |
| 11586 | MAEL | 0.75 | 0.039 | 1.03 | 0.175 |
| 11587 | ACAA1 | 0.24 | 0.039 | 0.42 | $5.4×10^{-4}$ |
| 11588 | GPATCH2L | 0.24 | 0.039 | 0.28 | 0.032 |
| 11589 | VPS35L | -0.23 | 0.039 | -0.52 | $8.8×10^{-6}$ |
| 11590 | MRPS35 | -0.26 | 0.039 | -0.10 | 0.307 |
| 11591 | BEST4 | 0.67 | 0.039 | 1.12 | 0.025 |
| 11592 | ITGA9 | -0.69 | 0.039 | -0.38 | 0.345 |
| 11593 | TBC1D8-AS1 | 1.06 | 0.039 | 0.18 | 0.641 |
| 11594 | PLSCR4 | -0.75 | 0.039 | -0.52 | 0.013 |
| 11595 | ENSG00000213939.4 | 1.12 | 0.039 | 2.05 | 0.01 |
| 11596 | NELL1 | -1.22 | 0.04 | -0.15 | 0.806 |
| 11597 | GEMIN5 | -0.30 | 0.04 | -0.12 | 0.274 |

| Rank | Gene identifier | Versus all log2FC | Versus all q value | Versus healthy log2FC | Versus healthy q value |
| --- | --- | --- | --- | --- | --- |
| 11598 | SIAH2-AS1 | -1.13 | 0.04 | -1.27 | 0.051 |
| 11599 | BCL7A | 0.52 | 0.04 | 0.37 | 0.001 |
| 11600 | TUBA1B | 0.43 | 0.04 | -0.19 | 0.071 |
| 11601 | OPCML | 0.82 | 0.04 | 1.42 | 0.021 |
| 11602 | DBF4 | -0.27 | 0.04 | -0.39 | 0.002 |
| 11603 | GEMIN8 | 0.46 | 0.04 | -0.04 | 0.806 |
| 11604 | LINC00933 | 0.75 | 0.04 | 0.49 | 0.18 |
| 11605 | LINC00987 | 1.11 | 0.04 | 1.95 | 0.014 |
| 11606 | ENSG00000273284.1 | -0.90 | 0.04 | -1.02 | 0.096 |
| 11607 | ENSG00000236985.1 | -1.99 | 0.04 | -0.00 | 0.999 |
| 11608 | GHRHR | 1.34 | 0.04 | 1.82 | 0.025 |
| 11609 | SEPTIN10P1 | 0.95 | 0.04 | 1.15 | 0.136 |
| 11610 | PFKFB3 | -0.79 | 0.04 | 0.10 | 0.405 |
| 11611 | CYB5D1 | 0.36 | 0.04 | 0.04 | 0.721 |
| 11612 | ENSG00000255326.1 | 1.04 | 0.04 | 0.85 | 0.163 |
| 11613 | FCMR | 0.55 | 0.04 | 1.14 | $5.3 \times 10^{-5}$ |
| 11614 | CD226 | 0.64 | 0.04 | 1.38 | 0.004 |
| 11615 | ENSG00000259932.1 | 1.37 | 0.04 | 0.42 | 0.707 |
| 11616 | PRR36 | 1.06 | 0.04 | 0.24 | 0.709 |
| 11617 | RIMBP3 | -1.08 | 0.04 | -1.38 | $4.5 \times 10^{-5}$ |
| 11618 | ATP6V1C1 | -0.41 | 0.04 | -0.28 | 0.003 |
| 11619 | WASIR2 | 1.21 | 0.04 | 0.69 | 0.417 |
| 11620 | SYNGAP1-AS1 | 1.22 | 0.04 | 2.39 | 0.006 |
| 11621 | KRT18P59 | 0.89 | 0.04 | 0.97 | 0.311 |
| 11622 | ACADVL | 0.23 | 0.04 | 0.42 | $7.2 \times 10^{-5}$ |
| 11623 | ENSG00000230490.4 | 1.19 | 0.04 | 0.19 | 0.825 |
| 11624 | KIF5A | 0.78 | 0.04 | 0.38 | 0.263 |
| 11625 | ENSG00000284633.2 | 1.22 | 0.04 | 1.10 | 0.225 |
| 11626 | ENSG00000261427.6 | 1.17 | 0.04 | 1.27 | 0.219 |
| 11627 | TMED7 | -0.20 | 0.04 | -0.07 | 0.311 |
| 11628 | TPM3P9 | -0.54 | 0.04 | -0.10 | 0.638 |
| 11629 | SNX20 | -1.43 | 0.04 | -0.15 | 0.806 |
| 11630 | STK16 | 0.28 | 0.04 | -0.03 | 0.783 |
| 11631 | GUCY2D | -1.26 | 0.04 | -0.15 | 0.806 |
| 11632 | SHROOM2 | 0.79 | 0.04 | 0.34 | 0.197 |
| 11633 | PATJ | -0.54 | 0.04 | -1.06 | $2.9 \times 10^{-5}$ |
| 11634 | ENSG00000254468.2 | -1.60 | 0.04 | -0.66 | 0.364 |
| 11635 | TUBB2B | 0.88 | 0.04 | 1.25 | $4.9 \times 10^{-6}$ |
| 11636 | EIF4HP1 | 1.34 | 0.04 | 1.14 | 0.222 |
| 11637 | CHMP4B | -0.31 | 0.04 | -0.03 | 0.748 |
| 11638 | AKAP3 | -0.70 | 0.04 | -0.06 | 0.831 |
| 11639 | FKBP10 | 0.30 | 0.04 | 0.11 | 0.279 |
| 11640 | PAPSS2 | 0.33 | 0.04 | -0.13 | 0.1 |
| 11641 | ENSG00000255182.2 | 0.49 | 0.04 | 0.35 | 0.36 |
| 11642 | UBA2 | -0.32 | 0.04 | -0.27 | 0.002 |
| 11643 | TMEM161B-DT | -0.35 | 0.04 | -0.12 | 0.509 |
| 11644 | ENSG00000287284.1 | -0.98 | 0.04 | -0.15 | 0.806 |
| 11645 | ENSG00000248884.1 | 1.27 | 0.04 | 1.55 | 0.06 |
| 11646 | ENSG00000259644.1 | -1.20 | 0.04 | -0.51 | 0.523 |
| 11647 | ENSG00000278434.1 | 1.28 | 0.04 | 1.56 | 0.052 |

| Rank | Gene identifier | Versus all log2FC | Versus all q value | Versus healthy log2FC | Versus healthy q value |
| --- | --- | --- | --- | --- | --- |
| 11648 | ENSG00000261766.1 | 1.13 | 0.04 | 0.78 | 0.347 |
| 11649 | ENSG00000183308.6 | 1.01 | 0.04 | 2.06 | 0.003 |
| 11650 | CPNE2 | -0.83 | 0.04 | -0.77 | $2.4×10^{-6}$ |
| 11651 | SLC25A26 | -0.28 | 0.04 | -0.15 | 0.117 |
| 11652 | CCDC27 | -1.27 | 0.041 | 0.00 | 0.999 |
| 11653 | SLC1A2 | -0.37 | 0.041 | -0.25 | 0.233 |
| 11654 | CCDC144CP | -1.17 | 0.041 | -1.12 | 0.261 |
| 11655 | PCDHGC3 | 0.44 | 0.041 | -0.07 | 0.359 |
| 11656 | DEAF1 | -0.36 | 0.041 | -0.65 | $4.7×10^{-6}$ |
| 11657 | ENSG00000287287.1 | 1.07 | 0.041 | 1.74 | 0.01 |
| 11658 | DDX58 | -3.58 | 0.041 | -1.60 | $1.1×10^{-4}$ |
| 11659 | LGALS7B | 0.91 | 0.041 | 0.67 | 0.482 |
| 11660 | HERC2P10 | -1.12 | 0.041 | -0.64 | 0.579 |
| 11661 | FNBP1 | -0.45 | 0.041 | -0.97 | $9.6×10^{-7}$ |
| 11662 | HECTD1 | -0.47 | 0.041 | -0.76 | $9.6×10^{-4}$ |
| 11663 | DESI1 | -0.32 | 0.041 | 0.01 | 0.957 |
| 11664 | NRAS | -0.22 | 0.041 | -0.40 | $7.0×10^{-5}$ |
| 11665 | SPTLC3 | -0.42 | 0.041 | -0.54 | 0.007 |
| 11666 | ENSG00000275894.1 | 1.17 | 0.041 | 1.05 | 0.19 |
| 11667 | ZNF417 | -0.22 | 0.041 | -0.04 | 0.847 |
| 11668 | CDHR5 | -1.76 | 0.041 | -0.03 | 0.976 |
| 11669 | ARL5A | -0.21 | 0.041 | -0.25 | 0.059 |
| 11670 | C5ORF34-AS1 | 0.86 | 0.041 | 0.86 | 0.149 |
| 11671 | MALINC1 | 0.39 | 0.041 | 0.61 | 0.039 |
| 11672 | FCGR2A | 1.42 | 0.041 | 1.53 | 0.027 |
| 11673 | UBTFL6 | 0.86 | 0.041 | 0.87 | 0.335 |
| 11674 | ENSG00000286533.1 | -1.23 | 0.041 | -0.53 | 0.405 |
| 11675 | KLF4 | -0.74 | 0.041 | -0.32 | 0.017 |
| 11676 | ENSG00000288811.1 | -1.47 | 0.041 | 0.33 | 0.634 |
| 11677 | PLA2G4A | -0.92 | 0.041 | -0.34 | 0.013 |
| 11678 | ADK | -0.48 | 0.041 | -0.88 | $1.5×10^{-7}$ |
| 11679 | KMT5AP1 | -1.17 | 0.041 | -2.03 | $7.3×10^{-4}$ |
| 11680 | LIPE | 0.30 | 0.041 | 0.37 | 0.014 |
| 11681 | TAF1A | -0.60 | 0.041 | -0.16 | 0.317 |
| 11682 | ENSG00000259345.7 | 0.76 | 0.041 | 0.57 | 0.206 |
| 11683 | ENSG00000273270.1 | 0.54 | 0.041 | -0.00 | 0.982 |
| 11684 | MRAP | 1.03 | 0.041 | 0.73 | 0.217 |
| 11685 | RN7SL220P | -1.28 | 0.041 | -0.45 | 0.606 |
| 11686 | KARS1 | -0.31 | 0.041 | -0.07 | 0.252 |
| 11687 | ENSG00000277879.1 | 0.56 | 0.041 | 0.23 | 0.395 |
| 11688 | ENSG00000243243.5 | -1.39 | 0.041 | -1.77 | 0.006 |
| 11689 | RNF11 | 0.33 | 0.041 | 0.33 | $5.9×10^{-5}$ |
| 11690 | RPS3AP20 | 0.89 | 0.041 | 0.59 | 0.351 |
| 11691 | ARL1 | -0.19 | 0.041 | -0.41 | $4.5×10^{-5}$ |
| 11692 | WFDC1 | 0.72 | 0.041 | -0.02 | 0.955 |
| 11693 | GKN2 | -0.76 | 0.041 | -0.48 | 0.442 |
| 11694 | RPS25P9 | 0.87 | 0.041 | 1.16 | 0.159 |
| 11695 | C11ORF65 | -0.62 | 0.041 | -0.41 | 0.339 |
| 11696 | HMGB1P6 | 0.34 | 0.042 | 0.37 | 0.087 |
| 11697 | TMIE | 1.10 | 0.042 | 1.59 | 0.033 |

| Rank | Gene identifier | Versus all log2FC | Versus all q value | Versus healthy log2FC | Versus healthy q value |
| --- | --- | --- | --- | --- | --- |
| 11698 | WASF4P | -1.00 | 0.042 | -1.08 | 0.077 |
| 11699 | FZD2 | 0.51 | 0.042 | 0.15 | 0.271 |
| 11700 | AP1AR | 0.45 | 0.042 | 0.61 | $2.7×10^{-6}$ |
| 11701 | ENSG00000286240.1 | 1.20 | 0.042 | 1.30 | 0.199 |
| 11702 | ENSG00000214770.3 | 1.20 | 0.042 | 1.12 | 0.307 |
| 11703 | MXD1 | 0.82 | 0.042 | 1.64 | $2.5×10^{-7}$ |
| 11704 | UNC45A | 0.23 | 0.042 | 0.03 | 0.73 |
| 11705 | C16ORF96 | 1.39 | 0.042 | 1.25 | 0.107 |
| 11706 | JARID2-AS1 | 1.48 | 0.042 | 2.10 | 0.019 |
| 11707 | PCDHB4 | 1.12 | 0.042 | 1.13 | 0.131 |
| 11708 | RNU6-598P | 0.91 | 0.042 | 0.94 | 0.373 |
| 11709 | LINC02356 | 1.17 | 0.042 | 1.76 | 0.031 |
| 11710 | ENSG00000212664.5 | 1.04 | 0.042 | 2.08 | 0.003 |
| 11711 | DYNC2H1 | -0.58 | 0.042 | -1.10 | $2.2×10^{-4}$ |
| 11712 | ADAMTS14 | 0.74 | 0.042 | 0.06 | 0.649 |
| 11713 | SLC9A3 | 0.48 | 0.042 | 0.17 | 0.507 |
| 11714 | ENSG00000261651.1 | 0.96 | 0.042 | 1.41 | 0.059 |
| 11715 | ENSG00000259232.2 | -0.98 | 0.042 | -0.15 | 0.806 |
| 11716 | ADCY6 | 0.33 | 0.042 | 0.38 | $8.4×10^{-5}$ |
| 11717 | ENSG00000278385.1 | 1.13 | 0.042 | 1.51 | 0.044 |
| 11718 | ENSG00000286714.1 | 0.79 | 0.042 | 1.06 | 0.118 |
| 11719 | ENSG00000283286.2 | -1.15 | 0.042 | -0.15 | 0.806 |
| 11720 | LINC02129 | 1.15 | 0.042 | 0.64 | 0.527 |
| 11721 | LINC01979 | 1.26 | 0.042 | 2.14 | 0.007 |
| 11722 | BRD9 | -0.22 | 0.042 | -0.33 | $9.0×10^{-4}$ |
| 11723 | ADAP1 | -2.01 | 0.042 | 0.04 | 0.97 |
| 11724 | HSD3B7 | -0.34 | 0.042 | -0.64 | $4.0×10^{-6}$ |
| 11725 | PML | -0.97 | 0.042 | -0.25 | 0.001 |
| 11726 | EIF2S2 | -0.38 | 0.042 | -0.11 | 0.283 |
| 11727 | ENSG00000260409.1 | 1.28 | 0.042 | 1.69 | 0.063 |
| 11728 | GATD1 | 0.25 | 0.042 | 0.14 | 0.051 |
| 11729 | SGCA | 0.48 | 0.042 | 0.33 | 0.115 |
| 11730 | MPLKIP | 0.20 | 0.042 | 0.17 | 0.136 |
| 11731 | ARHGAP27 | -1.10 | 0.042 | 0.05 | 0.732 |
| 11732 | ENSG00000286924.1 | 1.30 | 0.042 | 1.80 | 0.072 |
| 11733 | COL22A1 | -1.27 | 0.042 | -0.37 | 0.531 |
| 11734 | GUSBP11 | 0.25 | 0.042 | 0.44 | 0.002 |
| 11735 | NCLP1 | 1.05 | 0.042 | 1.16 | 0.212 |
| 11736 | ENSG00000267108.1 | 1.14 | 0.042 | 0.80 | 0.358 |
| 11737 | DESI2 | 0.39 | 0.042 | 0.24 | $9.6×10^{-4}$ |
| 11738 | GPR158 | -1.43 | 0.042 | -0.40 | 0.676 |
| 11739 | GBP6 | -2.26 | 0.042 | 0.24 | 0.827 |
| 11740 | ENSG00000284748.1 | -1.45 | 0.042 | -0.15 | 0.806 |
| 11741 | CCL3L3 | -1.94 | 0.042 | -0.48 | 0.442 |
| 11742 | SLC66A3 | 0.42 | 0.042 | -0.15 | 0.159 |
| 11743 | UBL7 | 0.30 | 0.042 | -0.06 | 0.567 |
| 11744 | ENSG00000258790.1 | -0.38 | 0.042 | -0.69 | 0.002 |
| 11745 | ENSG00000289543.1 | 1.04 | 0.042 | 1.41 | 0.1 |
| 11746 | INSYN1-AS1 | -1.28 | 0.042 | -0.31 | 0.753 |
| 11747 | ENSG00000288982.1 | 1.10 | 0.042 | 0.49 | 0.489 |

| Rank | Gene identifier | Versus all log2FC | Versus all q value | Versus healthy log2FC | Versus healthy q value |
| --- | --- | --- | --- | --- | --- |
| 11748 | KIF17 | 0.46 | 0.042 | 0.10 | 0.73 |
| 11749 | OXT | 1.00 | 0.043 | 0.99 | 0.113 |
| 11750 | MCM8 | -0.38 | 0.043 | -0.81 | $1.7×10^{-5}$ |
| 11751 | LINC02891 | 0.83 | 0.043 | 0.34 | 0.519 |
| 11752 | BCDIN3D-AS1 | 0.48 | 0.043 | -0.04 | 0.935 |
| 11753 | TRIM6 | 0.53 | 0.043 | 0.59 | $7.4×10^{-5}$ |
| 11754 | KCNMB3 | -0.74 | 0.043 | -0.53 | 0.142 |
| 11755 | ENSG00000228192.9 | 0.52 | 0.043 | 0.70 | 0.058 |
| 11756 | TCF3 | -0.39 | 0.043 | -0.79 | $4.9×10^{-7}$ |
| 11757 | GBP7 | -3.30 | 0.043 | -0.15 | 0.806 |
| 11758 | KRT39 | -1.37 | 0.043 | -0.15 | 0.806 |
| 11759 | ENSG00000234509.1 | 0.92 | 0.043 | 1.23 | 0.136 |
| 11760 | SOBP | -0.71 | 0.043 | -0.28 | 0.535 |
| 11761 | DNMT3A | -0.52 | 0.043 | -0.53 | $3.4×10^{-4}$ |
| 11762 | CBX3P9 | -1.36 | 0.043 | -0.55 | 0.558 |
| 11763 | NIFK-AS1 | -0.33 | 0.043 | -0.15 | 0.465 |
| 11764 | VSNL1 | 1.19 | 0.043 | 1.76 | 0.025 |
| 11765 | GNL3 | -0.57 | 0.043 | -0.36 | $2.6×10^{-4}$ |
| 11766 | DCDC2 | 1.33 | 0.043 | 1.96 | 0.064 |
| 11767 | ENSG00000269952.1 | -1.83 | 0.043 | 0.84 | 0.404 |
| 11768 | ENSG00000278963.1 | 1.15 | 0.043 | 2.06 | 0.009 |
| 11769 | ENSG00000285565.1 | 1.98 | 0.043 | 2.89 | 0.026 |
| 11770 | C4ORF3 | 0.47 | 0.043 | 0.80 | $2.7×10^{-7}$ |
| 11771 | MINDY1 | 0.57 | 0.043 | 0.07 | 0.623 |
| 11772 | ENSG00000269106.1 | 1.19 | 0.043 | 0.94 | 0.379 |
| 11773 | SGTA | -0.37 | 0.043 | -0.26 | 0.001 |
| 11774 | MEF2C | -0.54 | 0.043 | -0.15 | 0.313 |
| 11775 | TRIM60P14 | -1.18 | 0.043 | -0.49 | 0.615 |
| 11776 | DDX11L2 | 0.80 | 0.043 | 0.18 | 0.64 |
| 11777 | PTCHD4 | -0.95 | 0.043 | -0.38 | 0.391 |
| 11778 | ENSG00000286160.2 | 1.45 | 0.043 | 1.89 | 0.034 |
| 11779 | CTHRC1 | 0.47 | 0.043 | -0.00 | 0.998 |
| 11780 | CGB5 | 1.56 | 0.043 | 2.51 | 0.007 |
| 11781 | BRCA2 | -0.87 | 0.043 | -0.32 | 0.015 |
| 11782 | SSR4P1 | 0.41 | 0.043 | 0.48 | 0.075 |
| 11783 | ENSG00000272578.5 | 0.50 | 0.043 | 1.13 | 0.001 |
| 11784 | PPP3CB | -0.40 | 0.043 | -0.77 | $1.1×10^{-4}$ |
| 11785 | HSPB6 | 0.39 | 0.043 | 0.24 | 0.191 |
| 11786 | EIF2AK1 | -0.27 | 0.043 | -0.58 | $7.0×10^{-6}$ |
| 11787 | ENSG00000289073.1 | 1.18 | 0.043 | 1.51 | 0.074 |
| 11788 | PCDHGB4 | 0.42 | 0.043 | 0.11 | 0.469 |
| 11789 | ENSG00000255240.6 | -1.22 | 0.043 | -0.45 | 0.592 |
| 11790 | USP6NL | -0.41 | 0.043 | -0.08 | 0.468 |
| 11791 | OAT | 0.29 | 0.043 | -0.16 | 0.011 |
| 11792 | NEO1 | -0.50 | 0.043 | -0.28 | 0.051 |
| 11793 | PSMD6-AS2 | 0.62 | 0.043 | 1.58 | 0.002 |
| 11794 | CFD | -0.71 | 0.043 | -0.95 | $6.0×10^{-5}$ |
| 11795 | PLEKHA1 | 0.24 | 0.043 | -0.01 | 0.921 |
| 11796 | PPAN-P2RY11 | 1.23 | 0.043 | 1.64 | 0.028 |
| 11797 | MEX3C | 0.25 | 0.043 | 0.27 | 0.006 |

| Rank | Gene identifier | Versus all log2FC | Versus all q value | Versus healthy log2FC | Versus healthy q value |
| --- | --- | --- | --- | --- | --- |
| 11798 | FENDRR | -0.91 | 0.043 | -0.01 | 0.987 |
| 11799 | LINC02029 | 1.60 | 0.043 | 3.10 | $3.3×10^{-4}$ |
| 11800 | COL19A1 | 1.29 | 0.043 | 1.73 | 0.058 |
| 11801 | JHY | 0.44 | 0.043 | 0.14 | 0.447 |
| 11802 | NES | 0.44 | 0.043 | 0.05 | 0.825 |
| 11803 | AP3M1 | -0.24 | 0.044 | -0.27 | 0.005 |
| 11804 | ZNF426-DT | 0.76 | 0.044 | 0.51 | 0.195 |
| 11805 | ENSG00000279266.1 | -1.06 | 0.044 | -0.44 | 0.503 |
| 11806 | LHB | 1.36 | 0.044 | 1.85 | 0.017 |
| 11807 | GAD1 | 0.52 | 0.044 | 0.62 | 0.024 |
| 11808 | ENSG00000250629.1 | -1.31 | 0.044 | -0.58 | 0.465 |
| 11809 | CRYZL2P | 0.50 | 0.044 | -0.19 | 0.044 |
| 11810 | ENSG00000222017.1 | -2.45 | 0.044 | -0.47 | 0.545 |
| 11811 | PLCXD3 | -1.17 | 0.044 | -1.09 | 0.194 |
| 11812 | ENSG00000261120.1 | -1.10 | 0.044 | -1.03 | 0.11 |
| 11813 | ENSG00000280441.3 | -3.11 | 0.044 | -4.24 | 0.001 |
| 11814 | GBAP1 | 0.48 | 0.044 | 0.49 | $5.1×10^{-4}$ |
| 11815 | LINC02235 | -1.19 | 0.044 | -1.62 | 0.026 |
| 11816 | ENSG00000282849.1 | 1.15 | 0.044 | 2.52 | 0.001 |
| 11817 | SEC24AP1 | -1.30 | 0.044 | -0.39 | 0.753 |
| 11818 | ANAPC11 | 0.20 | 0.044 | -0.00 | 0.971 |
| 11819 | KNTC1 | -0.47 | 0.044 | -1.02 | $2.2×10^{-5}$ |
| 11820 | ENSG00000288595.1 | 1.04 | 0.044 | 1.09 | 0.175 |
| 11821 | HBBP1 | -1.31 | 0.044 | -0.49 | 0.46 |
| 11822 | CLEC11A | 0.27 | 0.044 | 0.21 | 0.028 |
| 11823 | ENSG00000268107.6 | 0.48 | 0.044 | 0.85 | 0.004 |
| 11824 | ASPH | -0.24 | 0.044 | -0.28 | $5.3×10^{-5}$ |
| 11825 | ENSG00000269954.2 | 1.33 | 0.044 | 3.01 | $5.5×10^{-4}$ |
| 11826 | MIPEP | -0.44 | 0.044 | -1.05 | $2.4×10^{-6}$ |
| 11827 | NDC1 | -0.28 | 0.044 | -0.52 | $2.2×10^{-5}$ |
| 11828 | TFAMP1 | 0.88 | 0.044 | 1.05 | 0.169 |
| 11829 | ENSG00000262560.1 | 1.62 | 0.044 | 2.62 | 0.009 |
| 11830 | C6ORF15 | 0.87 | 0.044 | 0.78 | 0.312 |
| 11831 | SERPINA5 | 1.32 | 0.044 | 0.57 | 0.442 |
| 11832 | BCAN-AS1 | 1.88 | 0.044 | 1.74 | 0.048 |
| 11833 | HSDL1 | 0.35 | 0.044 | 0.31 | 0.002 |
| 11834 | DENND2A | -0.69 | 0.044 | -1.24 | $1.3×10^{-5}$ |
| 11835 | ZNF527 | 0.42 | 0.044 | -0.05 | 0.753 |
| 11836 | ENSG00000232363.1 | 1.46 | 0.044 | 0.68 | 0.459 |
| 11837 | PGM2L1 | 0.26 | 0.044 | 0.06 | 0.595 |
| 11838 | ENSG00000257184.3 | 1.36 | 0.044 | 0.11 | 0.937 |
| 11839 | RHOBTB3 | -0.34 | 0.044 | -0.50 | 0.004 |
| 11840 | TTC39C | -0.45 | 0.044 | -0.88 | $9.8×10^{-5}$ |
| 11841 | BORCS7-ASMT | 1.70 | 0.044 | 2.47 | 0.032 |
| 11842 | ENSG00000267547.1 | -1.18 | 0.044 | -0.24 | 0.649 |
| 11843 | LINC02391 | 1.01 | 0.044 | 0.82 | 0.162 |
| 11844 | ENSG00000289255.1 | 1.10 | 0.044 | 1.63 | 0.048 |
| 11845 | ENSG00000286984.1 | -0.98 | 0.044 | -0.40 | 0.56 |
| 11846 | LCA5 | 0.27 | 0.044 | 0.14 | 0.456 |
| 11847 | ENSG00000288837.1 | 0.94 | 0.044 | 1.41 | 0.018 |

| Rank | Gene identifier | Versus all log2FC | Versus all q value | Versus healthy log2FC | Versus healthy q value |
| --- | --- | --- | --- | --- | --- |
| 11848 | METTL3 | -0.26 | 0.044 | -0.13 | 0.195 |
| 11849 | CYP11A1 | 1.27 | 0.044 | 2.25 | $4.9×10^{-4}$ |
| 11850 | ENSG00000228150.1 | 1.06 | 0.044 | 1.11 | 0.158 |
| 11851 | RPL4 | 0.42 | 0.044 | 0.08 | 0.321 |
| 11852 | MRGPRF-AS1 | -0.66 | 0.044 | -0.97 | 0.004 |
| 11853 | ENSG00000228484.3 | 1.09 | 0.044 | 1.35 | 0.086 |
| 11854 | ARAP3 | 0.27 | 0.044 | 0.14 | 0.243 |
| 11855 | ENSG00000265399.1 | 1.26 | 0.045 | 2.40 | 0.002 |
| 11856 | LIPN | 1.52 | 0.045 | 3.03 | $5.5×10^{-5}$ |
| 11857 | GPR162 | 1.08 | 0.045 | 0.77 | 0.025 |
| 11858 | ENSG00000285774.4 | 1.23 | 0.045 | 3.80 | $2.7×10^{-6}$ |
| 11859 | DTX3L | -1.43 | 0.045 | -0.50 | 0.001 |
| 11860 | SDR42E1 | 1.12 | 0.045 | 2.53 | 0.006 |
| 11861 | FOXO6 | 0.75 | 0.045 | 1.34 | 0.002 |
| 11862 | RAPGEF4 | -1.07 | 0.045 | -0.75 | 0.25 |
| 11863 | ENSG00000258744.3 | -0.38 | 0.045 | -0.28 | 0.093 |
| 11864 | AKR1D1 | 1.51 | 0.045 | 3.12 | $4.8×10^{-5}$ |
| 11865 | OAF | 0.37 | 0.045 | 0.71 | $4.4×10^{-5}$ |
| 11866 | LINC01943 | 0.69 | 0.045 | 1.77 | 0.001 |
| 11867 | SPTA1 | -1.64 | 0.045 | 0.15 | 0.879 |
| 11868 | AK4 | -0.49 | 0.045 | -0.18 | 0.164 |
| 11869 | FBXO7 | -0.27 | 0.045 | -0.17 | 0.013 |
| 11870 | ACSL1 | -0.61 | 0.045 | -0.34 | 0.001 |
| 11871 | ENSG00000257327.1 | 1.21 | 0.045 | 0.54 | 0.499 |
| 11872 | ENSG00000259341.2 | 1.25 | 0.045 | 1.48 | 0.076 |
| 11873 | FGGY | -0.36 | 0.045 | -0.74 | $5.3×10^{-6}$ |
| 11874 | LINC00487 | -1.48 | 0.045 | -0.22 | 0.689 |
| 11875 | RSPO4 | 0.81 | 0.045 | 0.97 | 0.139 |
| 11876 | GRM2 | 1.35 | 0.045 | 2.17 | 0.055 |
| 11877 | MRAP2 | 0.65 | 0.045 | -0.16 | 0.452 |
| 11878 | ENSG00000282988.2 | 0.74 | 0.045 | 1.60 | $2.6×10^{-4}$ |
| 11879 | ENSG00000285851.1 | -1.27 | 0.045 | -0.36 | 0.723 |
| 11880 | MAJIN | -1.09 | 0.045 | -0.36 | 0.639 |
| 11881 | CRKL | 0.20 | 0.045 | 0.38 | $4.3×10^{-4}$ |
| 11882 | ENSG00000240376.1 | 0.66 | 0.045 | 0.49 | 0.425 |
| 11883 | ARNTL2 | -0.67 | 0.045 | -0.43 | $4.4×10^{-4}$ |
| 11884 | SPATA7 | -0.57 | 0.045 | -0.72 | $2.8×10^{-4}$ |
| 11885 | ALMS1P1 | -1.91 | 0.045 | -1.07 | 0.184 |
| 11886 | PRR5-ARHGAP8 | -1.57 | 0.045 | 0.36 | 0.8 |
| 11887 | GOLGA4-AS1 | 0.52 | 0.045 | 0.41 | 0.015 |
| 11888 | PITX2 | 0.66 | 0.045 | 0.05 | 0.771 |
| 11889 | FAR2P3 | 1.43 | 0.045 | 0.61 | 0.649 |
| 11890 | NPTN-IT1 | -0.51 | 0.045 | -0.00 | 0.999 |
| 11891 | NRL | 0.36 | 0.045 | 0.65 | 0.023 |
| 11892 | ARHGEF2 | -0.47 | 0.045 | -0.12 | 0.077 |
| 11893 | ENSG00000279044.1 | -1.28 | 0.045 | -0.02 | 0.99 |
| 11894 | MYLK4 | -0.52 | 0.045 | -0.64 | 0.096 |
| 11895 | CBWD6 | -0.61 | 0.045 | -0.39 | 0.201 |
| 11896 | NBEAP2 | -1.16 | 0.045 | -1.27 | 0.137 |
| 11897 | FRG1JP | 0.41 | 0.046 | 0.34 | 0.313 |

| Rank | Gene identifier | Versus all log2FC | Versus all q value | Versus healthy log2FC | Versus healthy q value |
|---|---|---|---|---|---|
| 11898 | GNG3 | 1.09 | 0.046 | 1.44 | 0.061 |
| 11899 | RORA | -0.82 | 0.046 | -0.21 | 0.173 |
| 11900 | RNU6-45P | 0.89 | 0.046 | 0.82 | 0.238 |
| 11901 | ZNF664 | 0.31 | 0.046 | -0.03 | 0.79 |
| 11902 | STRAP | -0.32 | 0.046 | -0.33 | $2.8×10^{-5}$ |
| 11903 | SYT13 | 1.24 | 0.046 | 2.16 | 0.011 |
| 11904 | RPL28 | 0.15 | 0.046 | 0.21 | 0.023 |
| 11905 | CCDC171 | -0.57 | 0.046 | -1.01 | 0.002 |
| 11906 | FNBP1L | -0.48 | 0.046 | -0.68 | $2.9×10^{-4}$ |
| 11907 | HEXA-AS1 | 1.20 | 0.046 | 2.24 | 0.004 |
| 11908 | PER3 | -0.67 | 0.046 | -1.34 | $6.1×10^{-5}$ |
| 11909 | TRMT2B | -0.24 | 0.046 | -0.57 | $1.5×10^{-4}$ |
| 11910 | CFHR5 | -1.79 | 0.046 | -0.36 | 0.612 |
| 11911 | LINC01622 | 1.02 | 0.046 | 1.41 | $3.4×10^{-4}$ |
| 11912 | CALHM1 | 0.96 | 0.046 | 1.42 | 0.048 |
| 11913 | EPOR | 0.31 | 0.046 | -0.00 | 0.983 |
| 11914 | LONRF3 | 1.16 | 0.046 | 2.66 | $3.9×10^{-4}$ |
| 11915 | ARHGEF35 | 0.53 | 0.046 | 0.40 | 0.141 |
| 11916 | DDX55P1 | -1.27 | 0.046 | -1.58 | 0.119 |
| 11917 | ME3 | -0.33 | 0.046 | -0.53 | 0.004 |
| 11918 | ENSG00000257921.6 | -2.14 | 0.046 | -1.06 | 0.403 |
| 11919 | ENSG00000287507.1 | 1.19 | 0.046 | 1.90 | 0.021 |
| 11920 | SERINC3 | -0.25 | 0.046 | -0.26 | 0.002 |
| 11921 | CD177 | 1.41 | 0.046 | 1.48 | 0.055 |
| 11922 | OSTN-AS1 | 1.15 | 0.046 | 1.03 | 0.194 |
| 11923 | ENSG00000288604.1 | 0.78 | 0.046 | 0.76 | 0.165 |
| 11924 | ENSG00000227782.2 | 1.24 | 0.046 | 1.94 | 0.023 |
| 11925 | OCRL | 0.20 | 0.046 | 0.08 | 0.277 |
| 11926 | ENSG00000263280.3 | 1.23 | 0.046 | 1.95 | 0.025 |
| 11927 | UFL1-AS1 | 1.02 | 0.046 | 1.26 | 0.066 |
| 11928 | HNRNPL | -0.25 | 0.046 | -0.32 | $4.7×10^{-4}$ |
| 11929 | MEF2C-AS1 | -1.17 | 0.046 | -0.56 | 0.532 |
| 11930 | ENSG00000289307.1 | 0.82 | 0.046 | 0.38 | 0.558 |
| 11931 | C1ORF158 | 1.17 | 0.046 | 1.98 | 0.018 |
| 11932 | HDAC2-AS2 | -0.49 | 0.046 | -0.82 | 0.021 |
| 11933 | LINC02521 | 0.89 | 0.046 | 1.14 | 0.06 |
| 11934 | GOLGA6D | 1.21 | 0.046 | 0.81 | 0.494 |
| 11935 | ENSG00000186076.5 | 1.77 | 0.046 | 2.77 | 0.031 |
| 11936 | TICAM2-AS1 | -0.97 | 0.046 | -0.64 | 0.273 |
| 11937 | PVR | 0.60 | 0.046 | 1.11 | $1.1×10^{-6}$ |
| 11938 | LINC02469 | 1.11 | 0.046 | 1.79 | 0.019 |
| 11939 | ZEB1-AS1 | 0.41 | 0.046 | 0.38 | 0.032 |
| 11940 | PSG1 | 0.62 | 0.046 | 0.95 | 0.022 |
| 11941 | ERH | -0.19 | 0.046 | -0.02 | 0.824 |
| 11942 | NAA20 | 0.16 | 0.046 | 0.23 | 0.004 |
| 11943 | PFKFB4 | -0.56 | 0.046 | -0.62 | $1.4×10^{-4}$ |
| 11944 | CCDC122 | -0.25 | 0.047 | -0.31 | 0.025 |
| 11945 | ENSG00000283445.1 | 1.11 | 0.047 | 1.86 | 0.013 |
| 11946 | GBP2 | -1.78 | 0.047 | -0.94 | $9.1×10^{-4}$ |
| 11947 | ENSG00000257735.1 | 1.07 | 0.047 | 0.57 | 0.533 |

| Rank | Gene identifier | Versus all log2FC | Versus all q value | Versus healthy log2FC | Versus healthy q value |
| --- | --- | --- | --- | --- | --- |
| 11948 | DYNC1I2P1 | -1.12 | 0.047 | -0.69 | 0.493 |
| 11949 | RNF112 | 0.85 | 0.047 | -0.13 | 0.494 |
| 11950 | ANPEP | -0.43 | 0.047 | -0.22 | 0.004 |
| 11951 | ENSG00000251600.8 | 0.70 | 0.047 | 0.41 | 0.304 |
| 11952 | PHGDH | 0.80 | 0.047 | 0.53 | 0.078 |
| 11953 | LINC02580 | 0.88 | 0.047 | 0.45 | 0.463 |
| 11954 | ATP11A | -0.30 | 0.047 | -0.47 | 0.002 |
| 11955 | ENSG00000235319.1 | 1.12 | 0.047 | 1.23 | 0.126 |
| 11956 | PLCH1 | 0.87 | 0.047 | 0.91 | 0.08 |
| 11957 | H2AC12 | 1.15 | 0.047 | 1.12 | 0.205 |
| 11958 | ENSG00000213600.3 | 1.27 | 0.047 | 1.58 | 0.162 |
| 11959 | GRIN2A | -1.27 | 0.047 | -1.35 | $1.8×10^{-4}$ |
| 11960 | RIN3 | -0.41 | 0.047 | -1.02 | $5.6×10^{-7}$ |
| 11961 | ENSG00000284957.1 | 1.49 | 0.047 | 2.17 | 0.01 |
| 11962 | SEC61B | 0.22 | 0.047 | 0.27 | 0.029 |
| 11963 | PIPSL | -0.58 | 0.047 | -0.15 | 0.683 |
| 11964 | LINC02138 | 1.40 | 0.047 | 2.11 | 0.01 |
| 11965 | ENSG00000213777.5 | 1.15 | 0.047 | 1.87 | 0.014 |
| 11966 | RPL7AP31 | 0.92 | 0.047 | 0.92 | 0.243 |
| 11967 | LHFPL6 | -0.40 | 0.047 | -0.44 | $3.7×10^{-5}$ |
| 11968 | GRIK1-AS1 | -1.22 | 0.047 | -1.32 | 0.149 |
| 11969 | BATF | 1.23 | 0.047 | 1.84 | 0.039 |
| 11970 | OR2A7 | -1.51 | 0.047 | -0.83 | 0.512 |
| 11971 | EDNRB-AS1 | 1.11 | 0.047 | 1.22 | 0.212 |
| 11972 | SP7 | 1.26 | 0.047 | 1.95 | 0.005 |
| 11973 | HTR2B | 0.54 | 0.047 | 0.70 | 0.074 |
| 11974 | ENSG00000285816.1 | -0.61 | 0.047 | -0.18 | 0.239 |
| 11975 | CHMP4C | 1.32 | 0.047 | 1.61 | 0.046 |
| 11976 | ENSG00000218027.2 | 1.05 | 0.047 | 1.14 | 0.133 |
| 11977 | ENSG00000243008.2 | 1.32 | 0.047 | 1.19 | 0.296 |
| 11978 | ENSG00000287937.1 | 0.89 | 0.047 | 0.93 | 0.262 |
| 11979 | ZDHHC15 | 1.25 | 0.047 | 0.17 | 0.804 |
| 11980 | PAQR5 | 0.33 | 0.047 | -0.06 | 0.709 |
| 11981 | ZC3H12B | -0.90 | 0.047 | -1.60 | $1.9×10^{-4}$ |
| 11982 | RNU2-52P | -1.46 | 0.047 | -0.48 | 0.506 |
| 11983 | TXNDC2 | -1.02 | 0.047 | -1.02 | 0.108 |
| 11984 | ENSG00000279659.1 | 1.14 | 0.047 | 0.98 | 0.13 |
| 11985 | MSC | -1.20 | 0.048 | 0.14 | 0.464 |
| 11986 | ENSG00000261334.1 | 1.37 | 0.048 | 1.09 | 0.217 |
| 11987 | KIAA2013 | 0.41 | 0.048 | 0.58 | $4.2×10^{-5}$ |
| 11988 | CHRM5 | 1.05 | 0.048 | 1.59 | 0.11 |
| 11989 | LRRC15 | 0.55 | 0.048 | 0.63 | 0.043 |
| 11990 | INPP5A | -0.41 | 0.048 | -0.77 | $2.2×10^{-5}$ |
| 11991 | RPL23 | 0.54 | 0.048 | 0.09 | 0.284 |
| 11992 | ENSG00000279805.1 | -1.78 | 0.048 | -0.79 | 0.453 |
| 11993 | MEAK7 | -0.34 | 0.048 | -0.40 | 0.002 |
| 11994 | PAK1IP1 | 0.43 | 0.048 | 0.48 | 0.003 |
| 11995 | FHL3 | -0.63 | 0.048 | -0.56 | $2.4×10^{-5}$ |
| 11996 | TMEM91 | 0.49 | 0.048 | 0.69 | $5.9×10^{-5}$ |
| 11997 | ACKR2 | 1.00 | 0.048 | 0.24 | 0.665 |

| Rank | Gene identifier | Versus all log2FC | Versus all q value | Versus healthy log2FC | Versus healthy q value |
|---|---|---|---|---|---|
| 11998 | RTL8C | 0.49 | 0.048 | 0.01 | 0.891 |
| 11999 | ENSG00000274698.1 | 1.12 | 0.048 | 0.92 | 0.235 |
| 12000 | ENSG00000273759.1 | 0.98 | 0.048 | 1.53 | 0.066 |
| 12001 | PLEKHA6 | -0.60 | 0.048 | -0.58 | 0.008 |
| 12002 | CKMT2 | 0.54 | 0.048 | -0.23 | 0.335 |
| 12003 | TSPO | 0.25 | 0.048 | 0.07 | 0.648 |
| 12004 | ASIC4-AS1 | 1.04 | 0.048 | 0.94 | 0.33 |
| 12005 | OTULIN-DT | 0.85 | 0.048 | 1.34 | 0.01 |
| 12006 | ENSG00000256349.1 | 2.01 | 0.048 | 2.61 | 0.116 |
| 12007 | RIMBP3B | -1.98 | 0.048 | -2.03 | 0.169 |
| 12008 | KCNAB3 | 0.72 | 0.048 | 0.27 | 0.371 |
| 12009 | OXCT1-AS1 | 1.06 | 0.048 | -0.08 | 0.921 |
| 12010 | PPL | -1.03 | 0.048 | -2.05 | $3.1×10^{-5}$ |
| 12011 | ENSG00000275393.1 | -1.17 | 0.048 | -1.78 | 0.019 |
| 12012 | DNAJA1P2 | -1.10 | 0.048 | -0.02 | 0.982 |
| 12013 | ENSG00000272140.2 | 0.51 | 0.048 | 1.16 | 0.005 |
| 12014 | STK38L | -0.35 | 0.048 | 0.08 | 0.649 |
| 12015 | ZKSCAN7-AS1 | -1.05 | 0.048 | -1.25 | 0.055 |
| 12016 | RNA5-8SN2 | -1.21 | 0.048 | -0.21 | 0.783 |
| 12017 | MC1R | 0.31 | 0.048 | 0.39 | 0.006 |
| 12018 | HNRNPA1P6 | -0.99 | 0.048 | -0.95 | 0.28 |
| 12019 | ARL16 | -0.18 | 0.048 | -0.20 | 0.04 |
| 12020 | AHSA2P | 0.37 | 0.048 | 0.62 | $2.2×10^{-5}$ |
| 12021 | HMGCLL1 | 1.10 | 0.048 | 0.60 | 0.531 |
| 12022 | RNU6ATAC4P | 0.75 | 0.048 | 0.27 | 0.789 |
| 12023 | NMBR | -1.11 | 0.048 | -1.45 | 0.088 |
| 12024 | PLGLA | -1.33 | 0.049 | -1.14 | 0.247 |
| 12025 | SLC43A1 | -0.44 | 0.049 | -0.71 | $2.1×10^{-5}$ |
| 12026 | UROS | 0.24 | 0.049 | -0.09 | 0.216 |
| 12027 | DNAJC1 | -0.62 | 0.049 | -0.10 | 0.283 |
| 12028 | ENSG00000289347.1 | 0.92 | 0.049 | 1.73 | 0.013 |
| 12029 | SLC25A53 | -0.28 | 0.049 | -0.42 | 0.043 |
| 12030 | NR4A1AS | 1.29 | 0.049 | 2.63 | $6.4×10^{-4}$ |
| 12031 | ENSG00000237265.7 | -1.09 | 0.049 | -0.15 | 0.806 |
| 12032 | ENSG00000253746.1 | -0.76 | 0.049 | -0.98 | 0.007 |
| 12033 | ENSG00000273388.1 | -1.29 | 0.049 | -1.19 | 0.221 |
| 12034 | ENSG00000271554.1 | -2.16 | 0.049 | 0.20 | 0.743 |
| 12035 | TFPI2-DT | -1.95 | 0.049 | 0.16 | 0.874 |
| 12036 | IRGM | -1.53 | 0.049 | -0.12 | 0.885 |
| 12037 | GBA3 | -1.09 | 0.049 | -0.57 | 0.501 |
| 12038 | EDEM3 | -0.30 | 0.049 | -0.52 | $6.1×10^{-4}$ |
| 12039 | LRRC24 | -0.36 | 0.049 | -0.20 | 0.52 |
| 12040 | ATP10B | -0.96 | 0.049 | -0.01 | 0.996 |
| 12041 | SARS1 | 0.40 | 0.049 | 0.31 | 0.02 |
| 12042 | ENSG00000275173.1 | -1.12 | 0.049 | -0.15 | 0.806 |
| 12043 | GUF1 | -0.37 | 0.049 | -0.55 | $2.1×10^{-5}$ |
| 12044 | DAW1 | 1.48 | 0.049 | 1.90 | 0.006 |
| 12045 | ENSG00000288721.1 | -1.38 | 0.049 | -1.43 | 0.031 |
| 12046 | ABHD14A-ACY1 | 0.73 | 0.049 | 1.75 | 0.017 |
| 12047 | GTPBP2 | -0.65 | 0.049 | 0.10 | 0.188 |

| Rank | Gene identifier | Versus all log2FC | Versus all q value | Versus healthy log2FC | Versus healthy q value |
| --- | --- | --- | --- | --- | --- |
| 12048 | ENSG00000287467.1 | -1.23 | 0.049 | -1.24 | 0.101 |
| 12049 | NBEAP1 | 1.19 | 0.049 | 2.04 | 0.017 |
| 12050 | SNX11 | -0.48 | 0.049 | -0.13 | 0.226 |
| 12051 | SPDYE21 | -0.97 | 0.049 | -0.15 | 0.806 |
| 12052 | MED10 | 0.38 | 0.049 | 0.66 | $2.2 \times 10^{-4}$ |
| 12053 | ATP6V0E1 | 0.16 | 0.049 | 0.22 | 0.017 |
| 12054 | LINC02882 | -1.18 | 0.049 | -0.40 | 0.641 |
| 12055 | ENSG00000286221.1 | -1.43 | 0.049 | -1.19 | 0.295 |
| 12056 | ENSG00000279555.1 | 1.07 | 0.049 | 1.80 | 0.009 |
| 12057 | C6ORF52 | 0.61 | 0.049 | 0.98 | 0.031 |
| 12058 | PTPN1 | -0.47 | 0.049 | -0.04 | 0.718 |
| 12059 | GPS1 | 0.19 | 0.049 | 0.13 | 0.121 |
| 12060 | USP5 | 0.30 | 0.049 | 0.02 | 0.851 |
| 12061 | CEACAMP11 | -1.09 | 0.049 | -0.15 | 0.806 |
| 12062 | ASCL5 | 1.04 | 0.049 | 1.64 | 0.049 |
| 12063 | RPS14P5 | -1.11 | 0.05 | -1.01 | 0.228 |
| 12064 | ENSG00000260647.1 | 1.19 | 0.05 | 1.17 | 0.153 |
| 12065 | IMPG2 | -0.92 | 0.05 | -0.13 | 0.834 |
| 12066 | SHISA5 | 0.30 | 0.05 | 0.34 | 0.001 |
| 12067 | PPP2R5CP | -1.17 | 0.05 | 0.03 | 0.983 |
| 12068 | FGFR2 | 0.93 | 0.05 | 0.46 | 0.538 |
| 12069 | DES | -1.71 | 0.05 | -1.46 | 0.017 |
| 12070 | NOL9 | -0.27 | 0.05 | -0.36 | 0.006 |
| 12071 | RASL10B | 0.96 | 0.05 | 1.19 | 0.011 |
| 12072 | CD72 | -0.69 | 0.05 | -0.28 | 0.182 |
| 12073 | NBEAL2 | 0.69 | 0.05 | -0.01 | 0.925 |
| 12074 | PCDHB7 | 1.01 | 0.05 | -0.01 | 0.982 |
| 12075 | RPS18 | 0.18 | 0.05 | 0.17 | 0.11 |
| 12076 | HMGB1P31 | -0.91 | 0.05 | -1.42 | 0.016 |
| 12077 | IRAG2 | 1.03 | 0.05 | 1.73 | 0.033 |
| 12078 | LTK | -0.81 | 0.05 | -0.64 | 0.033 |
| 12079 | EPN1 | 0.16 | 0.05 | 0.00 | 0.973 |
| 12080 | PRDM8 | 0.31 | 0.05 | 0.49 | 0.002 |
| 12081 | APOM | 0.71 | 0.05 | 0.68 | 0.045 |
| 12082 | CTR9 | 0.24 | 0.05 | 0.02 | 0.84 |
| 12083 | LINC02893 | 1.25 | 0.05 | 0.93 | 0.352 |
| 12084 | BPESC1 | 1.05 | 0.05 | 0.52 | 0.609 |

**Supplementary Table S3.** The nine leading genes downregulated in fibroblasts receiving anti-Scl70-positive immunoglobulin compared with all other preparations. Results for the comparison with healthy controls are shown alongside the primary comparison.

| Rank | Gene identifier | Versus all log2FC | Versus all q value | Versus healthy log2FC | Versus healthy q value |
| --- | --- | --- | --- | --- | --- |
| 37 | SF3B3 | -0.98 | $4.4×10^{-23}$ | -0.99 | $3.0×10^{-7}$ |
| 41 | TWIST2 | -2.95 | $6.2×10^{-23}$ | -2.65 | $1.6×10^{-7}$ |
| 54 | CHD2 | -2.51 | $2.6×10^{-22}$ | -2.17 | $3.9×10^{-8}$ |
| 74 | CSNK1A1 | -1.06 | $2.3×10^{-21}$ | -1.06 | $9.2×10^{-7}$ |
| 95 | ANKRD28 | -1.79 | $1.4×10^{-20}$ | -1.62 | $1.1×10^{-5}$ |
| 107 | KMT2E | -1.58 | $3.1×10^{-20}$ | -1.56 | $7.9×10^{-7}$ |
| 109 | GNAI3 | -1.01 | $3.7×10^{-20}$ | -1.02 | $1.9×10^{-6}$ |
| 117 | SDCCAG8 | -1.11 | $6.9×10^{-20}$ | -1.16 | $1.0×10^{-6}$ |
| 123 | PDCD6IP | -0.84 | $9.0×10^{-20}$ | -0.83 | $1.1×10^{-5}$ |

**Supplementary Table S4.** Hallmark enrichment in fibroblasts receiving anti-Scl70-positive immunoglobulin compared with healthy controls. The normalized enrichment score, gene-set size and adjusted P value are shown for all 50 pathways.

| MSigDB Hallmark ID | Gene set | NES | Size | BH q value |
| --- | --- | --- | --- | --- |
| HALLMARK_MITOTIC_SPINDLE | Mitotic Spindle | -3.05 | 199 | $4.5×10^{-31}$ |
| HALLMARK_G2M_CHECKPOINT | G2M Checkpoint | -2.97 | 198 | $2.4×10^{-28}$ |
| HALLMARK_UV_RESPONSE_DN | UV Response Down | -2.93 | 144 | $3.5×10^{-23}$ |
| HALLMARK_E2F_TARGETS | E2f Targets | -2.61 | 200 | $6.1×10^{-19}$ |
| HALLMARK_P53_PATHWAY | P53 Pathway | 2.55 | 197 | $4.1×10^{-18}$ |
| HALLMARK_TNFA_SIGNALING_VIA_NFKB | TNFα Signaling via NF-κB | 2.32 | 198 | $2.3×10^{-13}$ |
| HALLMARK_UV_RESPONSE_UP | UV Response Up | 2.30 | 158 | $4.0×10^{-11}$ |
| HALLMARK_MYC_TARGETS_V1 | MYC Targets V1 | -1.87 | 199 | $8.6×10^{-6}$ |
| HALLMARK_PROTEIN_SECRETION | Protein Secretion | -2.02 | 96 | $2.6×10^{-5}$ |
| HALLMARK_ANDROGEN_RESPONSE | Androgen Response | -1.90 | 98 | $7.6×10^{-5}$ |
| HALLMARK_OXIDATIVE_PHOSPHORYLATION | Oxidative Phosphorylation | 1.67 | 200 | $1.5×10^{-4}$ |
| HALLMARK_PI3K_AKT_MTOR_SIGNALING | PI3K AKT mTOR Signaling | -1.80 | 103 | $5.5×10^{-4}$ |
| HALLMARK_APICAL_JUNCTION | Apical Junction | -1.61 | 193 | 0.002 |
| HALLMARK_ESTROGEN_RESPONSE_EARLY | Estrogen Response Early | 1.49 | 193 | 0.007 |
| HALLMARK_APOPTOSIS | Apoptosis | 1.48 | 160 | 0.011 |
| HALLMARK_INFLAMMATORY_RESPONSE | Inflammatory Response | 1.45 | 187 | 0.011 |
| HALLMARK_SPERMATOGENESIS | Spermatogenesis | -1.57 | 111 | 0.011 |
| HALLMARK_UNFOLDED_PROTEIN_RESPONSE | Unfolded Protein Response | 1.53 | 112 | 0.011 |
| HALLMARK_TGF_BETA_SIGNALING | TGF Beta Signaling | -1.48 | 54 | 0.04 |
| HALLMARK_INTERFERON_GAMMA_RESPONSE | Interferon Gamma Response | 1.33 | 193 | 0.041 |
| HALLMARK_KRAS_SIGNALING_UP | KRAS Signaling Up | 1.33 | 193 | 0.041 |
| HALLMARK_ESTROGEN_RESPONSE_LATE | Estrogen Response Late | 1.31 | 185 | 0.057 |
| HALLMARK_HYPOXIA | Hypoxia | 1.28 | 198 | 0.057 |
| HALLMARK_DNA_REPAIR | DNA Repair | 1.30 | 150 | 0.059 |
| HALLMARK_CHOLESTEROL_HOMEOSTASIS | Cholesterol Homeostasis | -1.38 | 74 | 0.062 |
| HALLMARK_MYC_TARGETS_V2 | MYC Targets V2 | 1.46 | 57 | 0.062 |
| HALLMARK_REACTIVE_OXYGEN_SPECIES_PATHWAY | Reactive Oxygen Species Pathway | 1.41 | 49 | 0.074 |
| HALLMARK_MTORC1_SIGNALING | mTORC1 Signaling | -1.31 | 199 | 0.075 |
| HALLMARK_IL2_STAT5_SIGNALING | Il2 STAT5 Signaling | 1.23 | 192 | 0.083 |
| HALLMARK_APICAL_SURFACE | Apical Surface | -1.38 | 41 | 0.098 |
| HALLMARK_EPITHELIAL_MESENCHYMAL_TRANSITION | Epithelial Mesenchymal Transition | -1.20 | 199 | 0.126 |
| HALLMARK_FATTY_ACID_METABOLISM | Fatty Acid Metabolism | -1.23 | 152 | 0.126 |
| HALLMARK_WNT_BETA_CATENIN_SIGNALING | Wnt Beta Catenin Signaling | -1.31 | 42 | 0.148 |
| HALLMARK_KRAS_SIGNALING_DN | KRAS Signaling Down | 1.18 | 160 | 0.169 |
| HALLMARK_HEME_METABOLISM | Heme Metabolism | -1.19 | 189 | 0.172 |
| HALLMARK_PANCREAS_BETA_CELLS | Pancreas Beta Cells | 1.22 | 29 | 0.273 |
| HALLMARK_COAGULATION | Coagulation | 1.13 | 128 | 0.281 |
| HALLMARK_NOTCH_SIGNALING | Notch Signaling | -1.17 | 32 | 0.29 |
| HALLMARK_ALLOGRAFT_REJECTION | Allograft Rejection | 1.10 | 175 | 0.293 |
| HALLMARK_MYOGENESIS | Myogenesis | -1.08 | 191 | 0.331 |
| HALLMARK_XENOBIOTIC_METABOLISM | Xenobiotic Metabolism | 1.07 | 190 | 0.331 |
| HALLMARK_PEROXISOME | Peroxisome | -1.08 | 101 | 0.34 |
| HALLMARK_GLYCOLYSIS | Glycolysis | -1.03 | 196 | 0.426 |
| HALLMARK_HEDGEHOG_SIGNALING | Hedgehog Signaling | -1.02 | 36 | 0.464 |
| HALLMARK_INTERFERON_ALPHA_RESPONSE | Interferon Alpha Response | 1.00 | 97 | 0.464 |
| HALLMARK_ANGIOGENESIS | Angiogenesis | 0.95 | 36 | 0.566 |
| HALLMARK_ADIPOGENESIS | Adipogenesis | 0.95 | 196 | 0.655 |
| HALLMARK_IL6_JAK_STAT3_SIGNALING | Il6 JAK STAT3 Signaling | 0.92 | 84 | 0.66 |
| HALLMARK_BILE_ACID_METABOLISM | Bile Acid Metabolism | -0.89 | 106 | 0.714 |
| HALLMARK_COMPLEMENT | Complement | 0.91 | 191 | 0.727 |

**Supplementary Table S5.** Overlap between the fibroblast anti-Scl70 response relative to healthy-control immunoglobulin and responses to TOP1 inhibitors. The experimental conditions, denominators and directional comparisons follow Table 1.

| TOP1-inhibitor response | All genes | | | Upregulated genes | | | Downregulated genes | | |
| --- | --- | --- | --- | --- | --- | --- | --- | --- | --- |
| | **Scl70 DE** | **Other** | **P value** | **Scl70 DE** | **Other** | **P value** | **Scl70 DE** | **Other** | **P value** |
| Human fibroblasts<br>Camptothecin 0–100 nM | 54%<br>(6727/12391) | 35%<br>(3264/9310) | $6.2×10^{-176}$ | 41%<br>(2705/6658) | 17%<br>(2526/15043) | $1.1×10^{-297}$ | 46%<br>(2637/5733) | 13%<br>(2123/15968) | $1.5×10^{-524}$ |
| Public topotecan<br>composite | 84%<br>(5681/6781) | 64%<br>(2466/3834) | $1.1×10^{-111}$ | 67%<br>(2014/2997) | 39%<br>(3001/7618) | $6.6×10^{-149}$ | 64%<br>(2431/3784) | 27%<br>(1812/6831) | $8.9×10^{-317}$ |
| MCF7 (GSE138442)<br>1 μM; 24 h | 37%<br>(3561/9587) | 26%<br>(1585/6151) | $7.1×10^{-51}$ | 26%<br>(1178/4559) | 13%<br>(1404/11179) | $6.8×10^{-87}$ | 28%<br>(1417/5028) | 11%<br>(1147/10710) | $1.9×10^{-158}$ |
| Astrocytes (GSE90052)<br>300 nM; 24 h | 29%<br>(2804/9704) | 15%<br>(990/6427) | $1.1×10^{-90}$ | 22%<br>(1026/4654) | 8%<br>(971/11477) | $2.4×10^{-114}$ | 24%<br>(1199/5050) | 5%<br>(598/11081) | $1.9×10^{-237}$ |
| Astrocytes (GSE90052)<br>300 nM; 48 h | 39%<br>(3791/9704) | 26%<br>(1641/6427) | $1.9×10^{-72}$ | 28%<br>(1317/4654) | 16%<br>(1804/11477) | $2.2×10^{-71}$ | 26%<br>(1294/5050) | 9%<br>(1017/11081) | $9.2×10^{-157}$ |
| NCI-60 (GSE116450)<br>10 nM; 24 h | 13%<br>(921/6972) | 8%<br>(326/3997) | $1.5×10^{-16}$ | 10%<br>(297/3110) | 7%<br>(523/7859) | $2.2×10^{-7}$ | 6%<br>(251/3862) | 2%<br>(176/7107) | $3.8×10^{-24}$ |
| NCI-60 (GSE116450)<br>1000 nM; 24 h | 64%<br>(4473/6972) | 44%<br>(1757/3997) | $7.4×10^{-94}$ | 55%<br>(1705/3110) | 24%<br>(1892/7859) | $1.2×10^{-202}$ | 48%<br>(1843/3862) | 11%<br>(790/7107) | $6.0×10^{-390}$ |

**Supplementary Table S6.** Overlap between the anti-Scl70 responses in fibroblasts and primary skeletal myoblasts. Overall and same-direction overlaps are shown at 24 and 72 hours among genes tested in both cell types.

| Myoblast time | Direction | Shared tested | Fibroblast DE | Myoblast DE | Overlap | Odds ratio | BH q |
| --- | --- | --- | --- | --- | --- | --- | --- |
| 24 h | all | 24273 | 11187 | 5178 | 3018 | 1.87 | $5.7×10^{-87}$ |
| 24 h | up | 24273 | 6595 | 2725 | 1320 | 2.90 | $1.4×10^{-139}$ |
| 24 h | down | 24273 | 4592 | 2453 | 1161 | 4.82 | $2.0×10^{-254}$ |
| 72 h | all | 24273 | 11187 | 3249 | 1697 | 1.33 | $5.0×10^{-14}$ |
| 72 h | up | 24273 | 6595 | 2183 | 777 | 1.55 | $2.0×10^{-19}$ |
| 72 h | down | 24273 | 4592 | 1066 | 259 | 1.40 | $7.6×10^{-6}$ |
